# Automated genomic surveillance report cards to enable pathogen control and elimination exemplified by cholera

**DOI:** 10.64898/2026.12.07.26369863

**Authors:** Evan P. Naughton, Mpanga Kasonde, Avril Coghlan, Jolynne Mokaya, Guus van de Steeg, Florent Lassalle, Kevin Pepper, Lia Bote, David Murphy, Harriet Ng’ombe, Charlie C. Luchen, Caroline Chisenga, Nicholas R. Thomson, Matthew J. Dorman

**Affiliations:** Department of Microbiology, Moyne Institute of Preventive Medicine, School of Genetics and Microbiology, Trinity College Dublin, Dublin 2, D02 PN40, Ireland; School of Mathematical and Statistical Sciences, College of Science and Engineering, University of Galway, University Road, Galway, H91 TK33, Ireland; Zambia Medicines Regulatory Authority (ZAMRA), Plot No. 2350/M, Off KK Int. Airport Road, Lusaka, Zambia; Wellcome Sanger Institute, Wellcome Genome Campus, Hinxton, Cambridgeshire, CB10 1SA, UK; Research Division, Centre for Infectious Disease Research in Zambia, Lusaka, Zambia; Department of Pathogen Molecular Biology, Faculty of Infectious and Tropical Diseases, London School of Hygiene and Tropical Medicine, Keppel Street, London, WC1E 7HT, UK

## Abstract

Falling sequencing costs have made pathogen genomic surveillance increasingly attainable, but its true value depends on whether genomic data reach decision-makers in formats that inform actionable decisions. Several vaccine-preventable diseases, including cholera, are targeted for elimination by 2030. Meeting such targets requires genomic evidence to be interpretable by public health teams and decision-makers, not by bioinformaticians alone. Genomic definitions have been incorporated into international cholera control guidelines by the Global Task Force on Cholera Control (GTFCC), offering an opportunity to use genomic reporting to support data-driven public health decision-making. Here, we use cholera as the exemplar for genomic reporting in support of pathogen elimination by presenting VibReport, an open-source application that converts the output of a routine analysis in the Pathogenwatch platform, into four ‘genomic surveillance report cards’, tailored to distinct audiences, from one-page Executive Summaries to exhaustive reports. Crucially, our reports assess *Vibrio cholerae* genomes against the GTFCC definition for epidemic cholera, with direct implications for a country’s cholera-free status. Together, Pathogenwatch and VibReport lower the barrier to using genomics to inform and report on cholera outbreaks, with VibReport’s reporting framework being applicable to any pathogen for which a genomic case definition exists.

## Introduction

To lower barriers to implementing genomics for controlling infectious disease, useful and interpretable reports need to be generated rapidly from genomic data. In many countries, pathogen genomic surveillance is becoming less constrained by the cost of whole-genome sequencing (WGS) ^1–6^, shifting attention towards what happens next – translating sequencing data quickly, and reliably, into something on which public health decision-makers can act. Facilitating the interpretation of genomic data is just as important to infectious disease control as the generation of genomic data.

Routine genomic surveillance and reporting are well-established for many pathogens, including *Mycobacterium tuberculosis*, SARS-CoV-2, and influenza ^7–14^. Beyond standardised sequencing and analysis, these surveillance systems strive to achieve recurring reporting ‘products’, aimed at defined audiences, which have defined routes into decision-making; as such, standardised WGS reporting templates for *M. tuberculosis* have been defined in some scenarios ^15,16^. The COVID-19 pandemic highlighted this problem visibly: WGS became the principal means of tracking SARS-CoV-2 variant emergence and lineage spread, and brought pathogen genomic sequencing into mainstream public discourse at unprecedented scale ^17,18^. In the UK, sequencing was coordinated by the COVID-19 Genomics UK (COG-UK) consortium, whose analyses were reported to the Scientific Advisory Group for Emergencies (SAGE) and simultaneously published openly ^19^. That openness continues to be the exception rather than the rule; for other priority pathogens, genomic reporting can operate as a ‘closed loop’: analyses are run within reference laboratories and reported to defined internal audiences, and the use of in-house protocols, tools, and thresholds means that the same data may yield different results across laboratories ^20,21^. Such pipelines may be automated, but are often built around a single, centralised infrastructure, and may need to be adapted over time as public health questions evolve, as with the COG-UK SARS-CoV-2 pipeline, which ran daily on the centralised CLIMB-COVID platform and was continually adapted to the most pressing analysis questions ^22^. Furthermore, they are not portable to settings or regions which carry the greatest burden of disease or need for genomic surveillance, and where access to bioinformatics tools and capacity remains fragmented ^6,23,24^.

Public web-based genomic analysis platforms have helped to close this gap by making analysis freely-available, rapid, and easy-to-use ^25–29^. Their outputs, including interactive dashboards, downloadable phylogenetic trees and data tables, detailed per-isolate reports, etc., are accurate and data-rich, but typically require trained bioinformaticians for their interpretation. During disease outbreaks, decisions must be made rapidly, requiring reports spanning collections of isolates, and which must be communicated to audiences with very different technical expectations and expertise ^25,30–32^. To our knowledge, no publicly-accessible tool converts outputs from open-access genomic analysis platforms into standardised reports containing multiple isolates, and whose contents are informed by and co-created with its target communities.

This gap matters most where the stakes of interpretation are highest. The World Health Organization (WHO) and the Pan American Health Organization (PAHO) have set 2030 targets for the elimination of several communicable diseases, many of which are vaccine-preventable ^33,34^. Cholera is one such disease, and the WHO/PAHO criterion for cholera elimination is the “absence of community transmission of epidemic *Vibrio cholerae* for at least three consecutive years” ^34,35^. Crucially, this criterion is framed around an organism – epidemic *V. cholerae*. Considerable momentum sits behind the cholera elimination target, not just in the Americas but globally: The Global Task Force on Cholera Control (GTFCC) ^36,37^ and the GTFCC Global Roadmap to End Cholera aim to reduce cholera deaths by 90% and eliminate the disease in 20 countries by 2030 ^38^. Guided in part by this global strategy, the African Union’s recent Call to Action committed 20 member states to ending recurring cholera outbreaks and to work towards elimination ^39,40^. Mass vaccination campaigns are also underway to support cholera elimination at a national level, such as work taking place in Cox’s Bazar, Bangladesh ^41–44^. Oral cholera vaccine is in limited supply following a recent global shortage ^45–47^, and decisions about how to direct its deployment can be influenced by knowing if a newly detected cholera case represents renewed epidemic transmission or a sporadic, endemic event. This requires precise knowledge of the pathogen(s) circulating, not just how many people are ill ^43,48^. Haiti declared itself cholera-free in February 2022 having met the three-year criterion, but reported a confirmed cholera case again eight months later ^49^. Genomics was required to investigate whether this represented ‘epidemic’ or ‘non-epidemic’ *V. cholerae*, a brand new importation, or the re-emergence of a previous resident lineage ^50,51^ (see Example 1 below).

Cholera is unusual among diseases targeted for elimination because we remain in the midst of an active pandemic to this day – the seventh pandemic began in 1961, making it the longest-running pandemic on record ^52^. A single toxigenic genomic lineage of *V. cholerae*, dubbed 7PET (<u>s</u>eventh <u>p</u>andemic <u>E</u>l <u>T</u>or), is responsible for all global cholera epidemics since 1961 ^48,53,54^. This finding has been incorporated into policy, making cholera an ideal disease to target using genomic reporting. The GTFCC Cholera-Free Status Framework defines cholera as a “disease caused by toxigenic *Vibrio cholerae* O1 or O139, carrying the *ctxAB* genes encoding the cholera toxin (CT), linked to the seventh pandemic lineage or any lineage that might emerge with similar properties” ^55^. All of these features can be determined using WGS, and the closing clause of the definition - which anticipates lineages that do not yet exist - can only be operationalised genomically. Therefore, genomic definitions are now integral to cholera elimination.

The practical consequence is that *V. cholerae* must be discriminated, not just detected. Beyond 7PET, the species contains a broad diversity of non-7PET lineages, which may cause sporadic cases or relatively small localised outbreaks, but have not been implicated in sustained epidemic transmission ^48,56^. Serogroup, historically used as an epidemiological proxy for epidemic potential, cannot distinguish 7PET and non-7PET lineages: while 7PET isolates are either serogroup O1 or O139, non-7PET lineages can also be one of almost 200 serogroups, including O1/O139 ^57–59^. While the GTFCC does not advise WGS for diagnostic purposes, it recommends sequencing to confirm whether isolates belong to 7PET or any lineage that might emerge with similar properties, and to characterise isolates further, particularly “when there is no established epidemiological link to a confirmed cholera case or source of exposure (particularly in countries on the path to eliminating cholera)” ^37^. Accordingly, 7PET and epidemic *V. cholerae* lineages, rather than all *V. cholerae*, are becoming the target for cholera control efforts ^36,37,48^.

In this manuscript, we use cholera as the exemplar for genomic reporting in support of pathogen elimination, developing the concept of a cholera ‘genomic surveillance report card’ (abbreviated throughout to ‘report card’): brief, structured reports intended for senior decision-makers who may not be genomics or cholera specialists. Such reports must avoid overly technical and ambiguous language, while remaining authoritative, to command the trust of those acting on them. We present VibReport, an R Shiny application ^60^ that automatically produces standardised, interpretable report cards from *V. cholerae* sequencing data (Figure 1a), built on genomic predictions and analyses from the Pathogenwatch platform ^26,108–110^ – whose lineage and sublineage classifications, serogroup calls, virulence gene detection, and AMR phenotype predictions have been shown to be highly accurate ^26,107^. The report cards are rooted in the GTFCC Cholera-Free Status Framework definition of epidemic cholera ^55^. *V. cholerae* isolates are assessed against that definition, so that report cards directly relate to elimination criteria. Inspired in part by previous, publicly-accessible reports used for other pathogens, such as *M. tuberculosis* and SARS-CoV-2 (e.g., ^16,19^), we identified and defined the essential components for a *V. cholerae* report card: virulence and AMR predictions, lineage and sublineage determination, SNP distances between isolates, and information on closest genomic relatives. VibReport’s framework and the logic underpinning it are fundamentally pathogen-agnostic, they can be applied to any pathogen targeted for elimination with an internationally-recognised case definition containing features identifiable from genomic data. As the GTFCC framework demonstrates, elimination programmes are increasingly likely to meet this condition. The framework can also look beyond a fixed case definition. Much like the WHO’s SARS-CoV-2 variants of concern and variants of interest ^18^, VibReport separates “isolates of concern”, which meet the clinically relevant case definition, from “isolates of interest”, which are also flagged based on genomic evidence (for *V. cholerae*, toxigenic, non-7PET, O1/O139 isolates). The criteria for both tiers can be revised as understanding of the pathogen’s biology develops.

**Figure 1.**
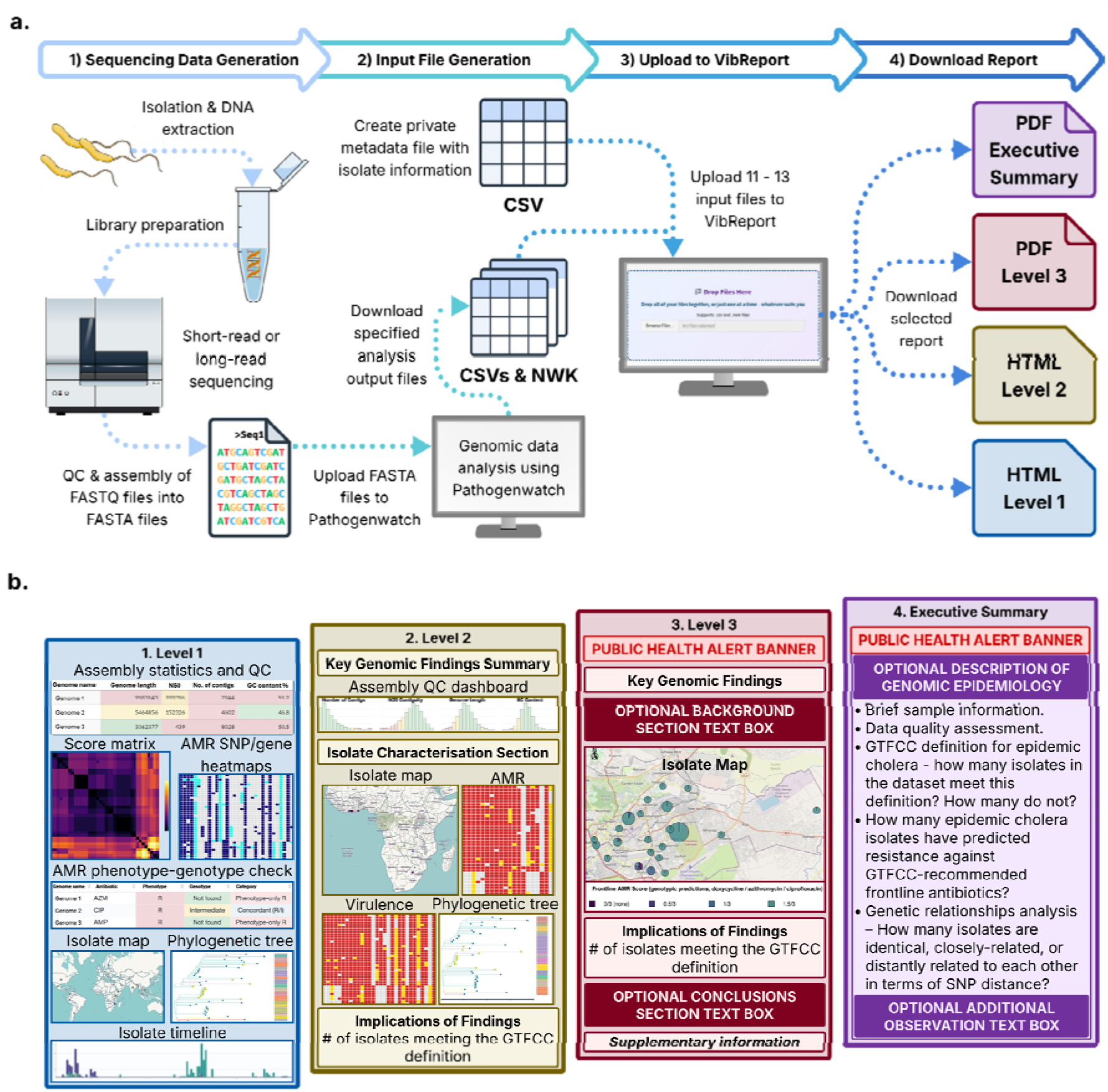
Overview of VibReport. (a): Schematic summarising how data are uploaded to VibReport to generate one of four report card formats. The 13 input files comprise 12 Pathogenwatch outputs and a user-provided private metadata file. As the ‘AMR Genes’ and ‘AMR Variants’ files may not be available for every collection, VibReport also accepts 11 or 12 files, generating reports from whichever of these two files are available. Panel (b): Graphical overview of the contents of each VibReport report card format. Level 1 (1) and Level 2 (2) reports are HTML-based and contain interactive elements. Level 3 (3) and Executive Summary (4) reports are PDF documents, with minimal text and figures, to ensure clarity of message. Each report contains text and figures tailored to audience needs, summarised here, and expanded upon in the manuscript.

### Report card formats & audiences

VibReport generates four report card types: Level 1, Level 2, Level 3, and an Executive Summary (Table 1, Figure 1). These report card formats, and VibReport itself, were designed through partnership and consultation with a range of stakeholders involved in national and regional cholera control, as well as experts in pathogen genomic reporting, data analysis, and engagement with senior decision-makers in public health. Each report is tailored to different levels of scientific expertise, reflecting the evolving audience as reports move from local bioinformaticians to outbreak response coordinators, and ultimately to policy-makers and public health decision-makers (Table 1; Figure 1). Detail decreases progressively from Level 1 to Executive Summary whilst the emphasis on data reliability and clear communication of findings relevant to public health increases (Table 1; Figure 1). Full descriptions of report card contents and formatting are provided in the Methods and Text S1.

**Table 1:**
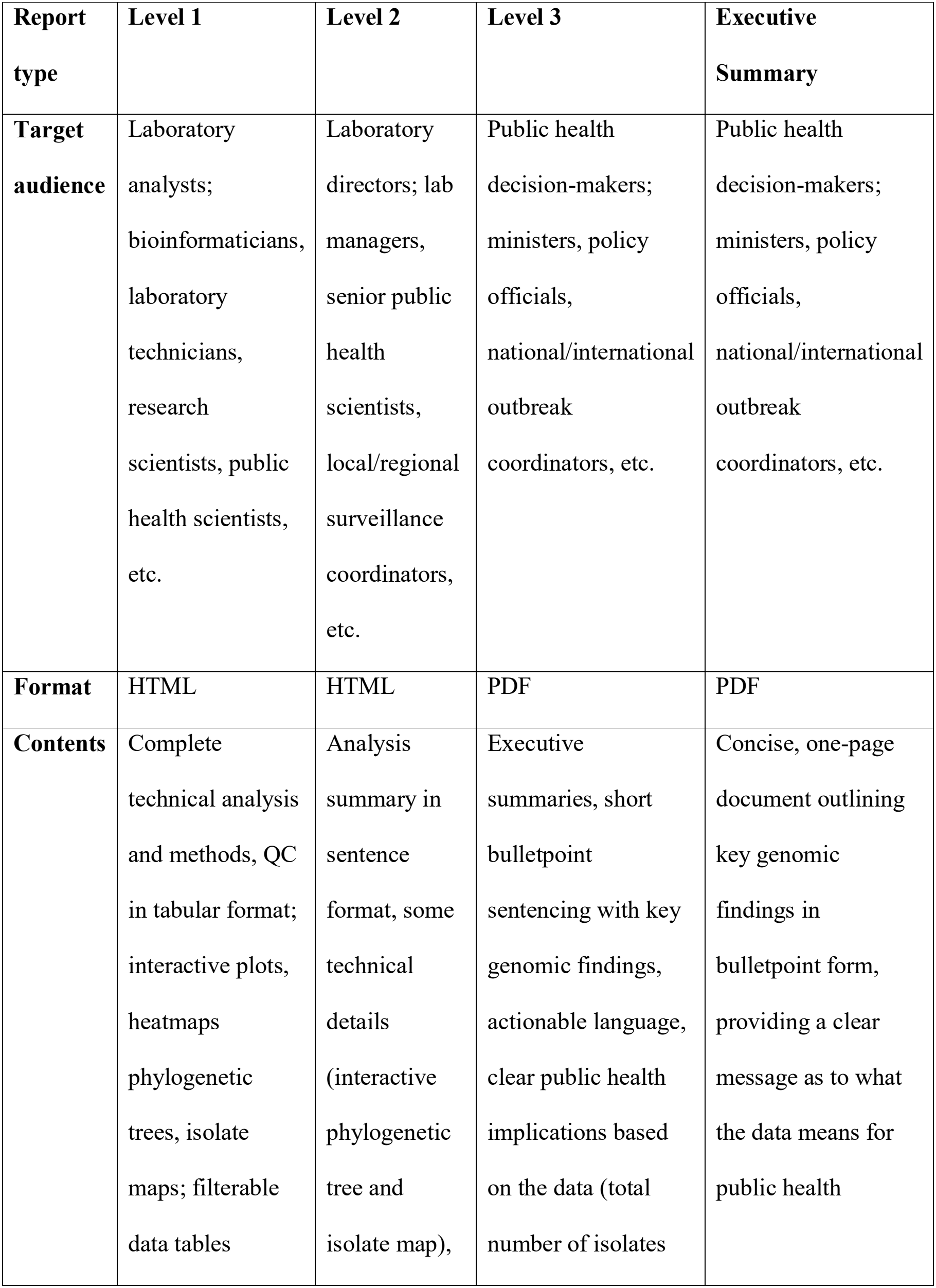
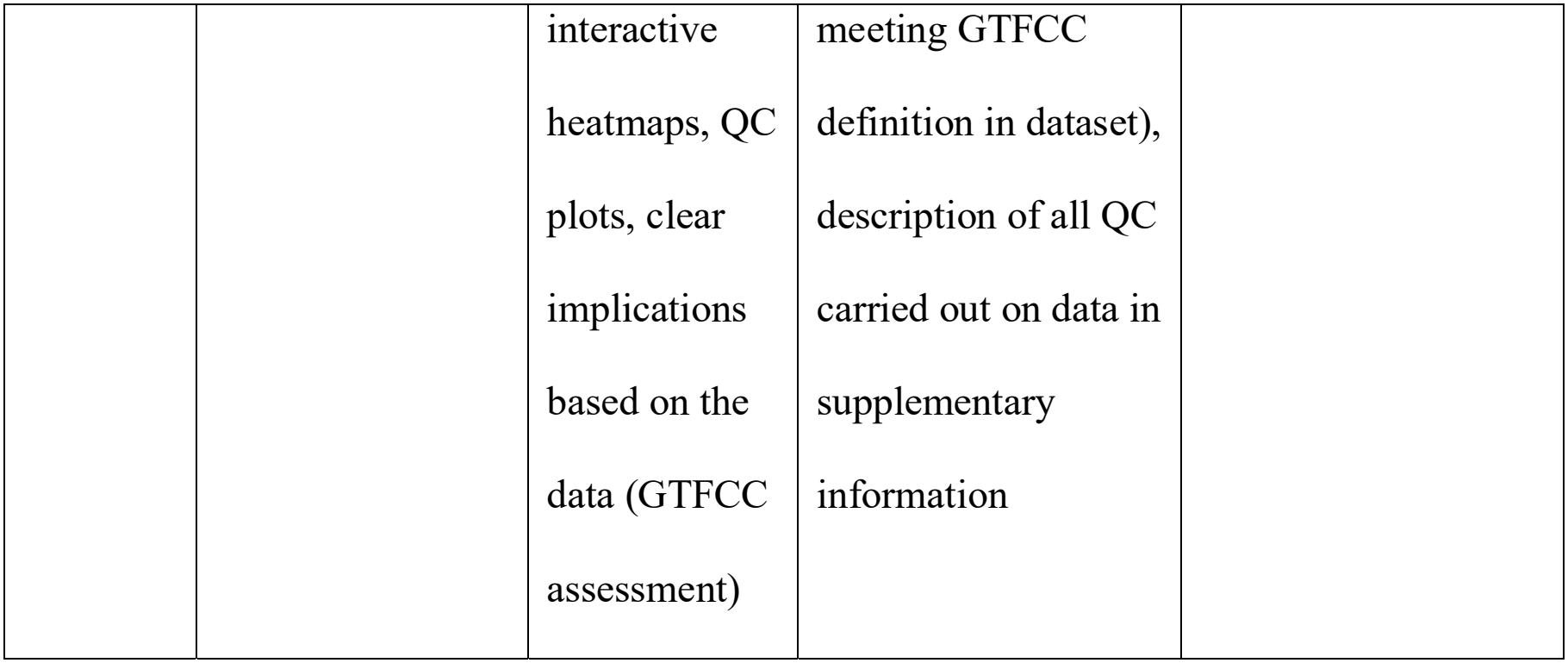
Four report formats which VibReport can produce. Example reports are available in Files S2-S5.

### Report cards generated from real, published outbreak scenarios

In order to demonstrate the functionality and utility of VibReport, the *V. cholerae* genomes in 17 published articles were used as test cases (Table 2), chosen to exemplify varying outbreak scenarios, sequence collections, and data quality. Some datasets describe geographically localised outbreaks with small numbers of isolates, and others contain large numbers of geographically-dispersed isolates from (inter)national outbreaks (Table 2). The report cards generated from these datasets (Files S2-S5) demonstrate that Pathogenwatch and VibReport can (a) process real *V. cholerae* genomic data derived from a range of sources, sequencing technologies and chemistries, (b) recapitulate published findings, and (c) report succinct information relevant to public health and cholera control.

**Table 2:** Test datasets used with VibReport. *: 249 genomes in the Pathogenwatch collection, one of which we removed due to a duplicated isolate name; “354”.

| **Dataset name** | **What does this highlight/illustrate?** | **Number of isolates (analysed by Pathogenwatch)** | **Citation (where available)** | **Link to Pathogenwatch collection (if available)** | **Pathogenwatch version used to create files in File S7** |
|---|---|---|---|---|---|
| Bangladesh | City-level 7PET *V. cholerae* outbreak scenario | 38 | <sup>97</sup> | https://pathogen.watch/collections/r8LKU4qGLFSHY5edMmXDJV-vibriowatch-collection-george-et-al-2017 | V96 |
| China | Localised outbreaks of cholera-like disease caused by toxigenic, O1, non-7PET *V. cholerae* | 13 | <sup>65</sup> | https://pathogen.watch/collections/xhzuPadELfrb3ssjJo8GDw-vibriowatch-collection-luo-et-al-2016 | V96 |
| DRC | Example of a minimal dataset – small, localised 7PET *V. cholerae* outbreak | 4 | <sup>98</sup> | Genomes and metadata available in File S7 | V96 |
| Ethiopia | Multi city-level 7PET *V. cholerae* outbreak scenario | 24 | <sup>99</sup> | Genomes and metadata available in File S7 | V89 |
| Haiti 2022 | 7PET cholera re-emergence scenario; investigation of outbreak origins | 16 | <sup>51</sup> | Genomes and metadata available in File S7 | V89 |
| Haiti 2013/2017 | Country-level 7PET *V. cholerae* outbreak scenario | 89 | <sup>100</sup> | https://pathogen.watch/collections/qjyoQnkVdVtS3EFgVKTMuQ-vibriowatch-collection-paisie-et-al-2023 | V96 |
| India | Regional-level 7PET *V. cholerae* outbreak scenario | 20 | <sup>101</sup> | Genomes and metadata available in File S7 | V96 |
| Kenya | Regional-level 7PET *V. cholerae* outbreak scenario | 96 | <sup>102</sup> | Genomes and metadata available in File S7 | V89 |
| Latin America | Multi-country analysis over many years; large, historically-significant dataset; highlights distinction between 7PET and non-7PET *V. cholerae* | 248* | <sup>48</sup> | https://pathogen.watch/collections/jGCgStKz114zTKxFAT3M3L-vibriowatch-collection-domman-et-al-2017 | V96 |
| Lebanon | Country-level 7PET *V. cholerae* outbreak scenario; co-circulation of 7PET sublineages | 29 | <sup>103</sup> | Genomes and metadata available in File S7 | V23.5.2 |
| Malawi | Pathogenwatch QC; Country-level 7PET *V. cholerae* outbreak scenario; small number of analysis isolates | 8 | <sup>104</sup> | Genomes and metadata available in File S7 | V89 |
| Malaysia | Regional-level 7PET *V. cholerae* outbreak scenario; Isolates have no predicted resistance to frontline antibiotics for cholera | 25 | <sup>105</sup> | Genomes and metadata available in File S7 | V89 |
| Mutreja | Multi-country analysis over many years; large, historically-significant dataset; | 125 | <sup>54</sup> | https://pathogen.watch/collections/8ZVi3AjiDGsbNbr1Gsm6Gb-vibriowatch-collection-mutreja-et-al-2011 | V89 |
| PulseNet Africa | Multi-country analysis; Inclusions of non-7PET *V. cholerae*; demonstration of VibReport lineage disambiguation methods | 67 | <sup>70</sup> | Genomes and metadata available in File S7 | V89 |
| Switzerland | Non-7PET *V. cholerae*; high genetic diversity | 31 | <sup>106</sup> | Genomes and metadata available in File S7 | V89 |
| Yemen | Country-level 7PET *V. cholerae* outbreak scenario; Inclusion of some non-7PET *V. cholerae*; large sample number; handling of AMR phenotype data and presentation of key AMR analysis results | 225 | <sup>68</sup> | https://pathogen.watch/collections/9gFoZKgx1Phs5tzd2JzvNf-vibriowatch-collection-lassalle-et-al-2023 | V89 |
| Zambia | Country-level 7PET *V. cholerae* outbreak scenario; co-circulation of 7PET sublineages; 7PET SNP distance check | 32 | <sup>71</sup> | Genomes and metadata available in File S7 | V89 |

#### Example 1 – Distinguishing 7PET and non-7PET V. cholerae during an outbreak

Countries that have not experienced cholera for an extended period are vulnerable to cholera re-emergence, particularly where water and sanitation infrastructure are fragile or subject to disruption ^61–63^. In such settings, it is of critical importance to determine rapidly whether an emerging cholera outbreak is caused by epidemic 7PET *V. cholerae*, or by a non-7PET lineage associated with localised, self-limiting disease ^48,64^. If *V. cholerae* meet the GTFCC definition for epidemic cholera, the timely communication of this – as well as locally relevant information on the strains causing disease – to decision-makers can directly inform the scale and urgency of the public health response mounted.

Haiti provides a compelling illustration of this scenario. Pandemic cholera was introduced into Haiti in October 2010, in an epidemic leading to over 820,000 cases and 9,792 reported deaths ^49,50^. Following sustained control efforts, Haiti recorded its last confirmed case in January 2019, and was declared cholera-free in February 2022 after three years of no confirmed cases ^49,50^. On 30 September 2022, two patients presented with acute watery diarrhoea in the greater Port-Au-Prince area. Within days, they were confirmed by culture to be infected with *V. cholerae* serogroup O1 ^49,50^. Just over three months later, over 20,000 suspected cases had been reported nationally ^49^. Genomic analysis showed that *V. cholerae* isolated from the index case in 2022 were closely related to *V. cholerae* isolated in Haiti during the previous epidemic in 2013, and to Nepalese isolates from 2010 linked to the introduction event ^50,51^. The 2022 isolate was genetically distinct from contemporaneous isolates circulating in Bangladesh, and from Mexican isolates from 2013 linked previously to regional spread, suggesting that the 2022 outbreak was likely to be a re-emergence of a sublineage persisting in the region, rather than a result of a new intercontinental importation of 7PET ^50,51^.

We produced report cards from 16 other Haitian isolates collected in late 2022 ^51^ (Table 2). Our reports confirmed that all 16 isolates met the GTFCC definition for epidemic cholera; all were assigned to 7PET (PopPUNK cluster VC1) and carried *ctxAB*. This triggered a plain-language ‘public health concern’ notification in the Level 3 and Executive Summary reports, stating unambiguously that 16 of 16 isolates (100%) meet the GTFCC definition for cholera (Figure S1(a)). The Executive Summary report highlights that all 16 isolates were predicted to be partially resistant to ciprofloxacin, but were not predicted to resist the other GTFCC-recommended frontline antibiotics doxycycline or azithromycin (File S2), consistent with the genotypic and phenotypic resistance profiles described by Walters *et al*. ^51^. The reports described the genetic diversity of these isolates as very low (median: 1 SNP; IQR: 0-1 SNPs), with 12 isolates genetically identical to at least one other, and the remaining four isolates differing by only 1-5 SNPs from their nearest neighbour. VibReport summarises this concisely, indicating to a reader that low genetic diversity may indicate recent transmission and/or a common-source outbreak. This choice of wording has clear implications for decision-making about the public health response required for such an outbreak, while presenting data factually, and avoiding overinterpretations or making recommendations. Level 1 and Level 2 reports supplement these narrative statements with contextual phylogenetic trees (see Methods and Text S1 for details). The phylogeny in this example is consistent with published maximum-likelihood trees: the 2022 Haitian isolates cluster together, and their closest contextual relatives are the index case isolate, Haitian isolates from the preceding epidemic period (2010-2013), and Mexican isolates from 2013 (Files S4, S5; ^50,51^). Well-established phylogenetic relationships between 2010 Haitian isolates and Nepalese isolates were also recapitulated (Files S4, S5; ^50,51^). Although phylogenetic trees are deliberately excluded from Level 3 and Executive Summary reports (see Text S1), a user could add discussion of these results using the free-text ‘Conclusions Section’ or the ‘Additional Observations’ field, respectively (Text S2).

VibReport has a specific use-case in scenarios where identification of toxigenic O1 *V. cholerae* could provide insufficient or misleading information for public health decision-making. Between 2005 and 2014, a series of sporadic cholera cases caused by *ctx*^+^ *V. cholerae* O1 isolates were reported in Zhejiang Province, China ^65^. Conventional diagnostic microbiology practice would define these as cholera cases ^37^. However, genomic characterisation by MLST showed that all Zhejiang isolates (n = 13) belonged to non-7PET sequence types (STs) and lineages ^65^. Whilst all of these isolates were initially defined as *ctx*+ by PCR, WGS data showed that only a single isolate carried an intact CTX prophage with complete *ctxAB* genes in its genome; the remainder harboured partial prophage remnants from which *ctxAB* had been lost ^65^.

We generated report cards for the Zhejiang isolates (Table 2). In contrast to the Haitian reports, VibReport generated a gold-bordered notification indicating that an “Isolate of Interest” had been detected – specifically, the toxigenic O1 isolate (Figure S1(b)). The report clearly explains why this isolate does not meet the GTFCC definition, and explains that while it may represent a localised public health concern, it is not expected to cause epidemic cholera. Just underneath this notification (File S3), VibReport generated a second green-bordered notification, stating: “Isolates with No Epidemic/Pandemic Potential – The remaining 12 of 13 isolates meeting quality thresholds (92.3%) show little or no evidence of epidemic or pandemic potential” (Figure S1(b)). Although the ‘Isolate of Interest’ carried *ctxAB*, it was not assigned to 7PET; the remaining isolates lacked intact *ctxAB* genes entirely.

AMR data presented in the Executive Summary report showed that 11 of 13 isolates (84.6%) were predicted to resist ciprofloxacin, whilst none were predicted to resist doxycycline or azithromycin (File S2). Pathogenwatch correctly resolved the lineage assignments across the dataset, consistent with the MLST and lineage assignments reported by Luo *et al* (Files S2-5; ^65^). The presence of non-7PET lineages was underscored by the high genetic diversity observed across the full dataset (median: 266 SNPs; IQR: 157-3,564 SNPs). The VibReport contextual phylogenetic tree (Files S4, S5) recapitulates the relationships depicted in the original paper ^65^, and extended this analysis using Pathogenwatch core genome clustering to include additional contextual genomes in the phylogeny, framing the Zhejiang isolates within a broader epidemiological framework.

The public health implications of distinguishing between 7PET and non-7PET isolates using genomics are considerable. In isolation, conventional microbiology data from these toxigenic O1 *V. cholerae* may suggest the presence of epidemic cholera, and might prompt an escalated outbreak response. VibReport’s genomic assessment, in contrast, communicates clearly to decision-makers that none of these toxigenic O1 *V. cholerae* isolates belonged to the high-risk 7PET lineage. Non-7PET lineages such as MX-2 and L3b, as found in the Zhejiang dataset ^65^, are generally associated with localised, self-limiting disease and have not demonstrated the capacity for explosive intercontinental transmission, which is characteristic of 7PET ^48^. Figure S1 depicts how contrasting coloured ‘banner’ notifications are presented visually in reports for both datasets. Automated report cards which distinguish these genomic lineages have direct implications both for the scale of the response mounted, and for the wider framing of outbreaks.

#### Example 2 – Presentation of AMR results relevant to public health

The Yemen dataset (Table 2), comprising 225 *V. cholerae* genomes isolated from 56 locations across Yemen from July 2018 to October 2019, illustrates the AMR assessment capabilities of VibReport using data from a well-characterised epidemic involving multidrug resistant (MDR) *V. cholerae*. The Yemeni cholera epidemic began in September 2016, and has been described as the largest documented cholera epidemic of modern times, with over 1.1 million suspected cases recorded across the first two major epidemic waves ^66^. Weill *et al.* characterised the outbreak genomically using 42 isolates collected between 5 October 2016 and 31 August 2017, demonstrating that both waves were caused by a single clonal expansion of T13, a sublineage of 7PET which originated in South Asia, spreading to Yemen via East Africa, and which was sensitive to antimicrobials commonly used for the treatment of cholera ^67^. Subsequently, Lassalle *et al.* reported that the Yemeni cholera outbreak underwent a shift in AMR patterns during late 2018, coinciding with the clonal expansion of a population of T13 *V. cholerae* in Yemen, and the acquisition of an incompatibility type C (IncC) plasmid (pCNRVC190243) carrying a transposon conferring an MDR phenotype ^68^. This plasmid conferred resistance to macrolides including azithromycin, third-generation cephalosporins, streptomycin, and sulphonamides. Resistance to tetracyclines, including doxycycline, was not observed ^68^.

VibReport found that 209 of the 225 isolates in this dataset (92.9%) met established quality thresholds and the GTFCC definition for epidemic cholera. Of these 209 isolates, 138 (66%) had predicted resistance to azithromycin, 209 (100%) had predicted partial resistance to ciprofloxacin, and no resistance to other frontline antibiotics such as doxycycline was predicted. Based on this information, VibReport’s Frontline AMR Score (detailed in Methods and Text S1) calculated a score of 1.5/3 for 138 isolates (66%) – meaning they were predicted to resist azithromycin and to resist ciprofloxacin partially. The remaining 71 isolates (34%) received a score of 0.5/3 – meaning they only had predicted partial resistance to ciprofloxacin. The dominance of azithromycin resistance is consistent with the original report of the IncC plasmid acquisition by these isolates ^68^. VibReport provides plasmid presence/absence data using results from the PlasmidFinder tool in Pathogenwatch ^69^, and reported the presence of IncC plasmids in 139 of 225 isolates (61.8%). The Level 1, 2, and 3 reports (Files S3-S5) superimpose Frontline AMR Scores on static (Level 3 report) and interactive (Level 1 and 2) maps of *V. cholerae* isolate origins (Figure 2), and the Level 1 report provides users with a temporal view of isolates in the collection in the form of an Isolate Collection Timeline, coloured by Frontline AMR Score. VibReport allows for the visualisation of contrasting resistance profiles observed between isolates from 2018 and isolates from 2019 as a result of the IncC plasmid acquisition event, consistent with previous observations ^68^.

**Figure 2:**
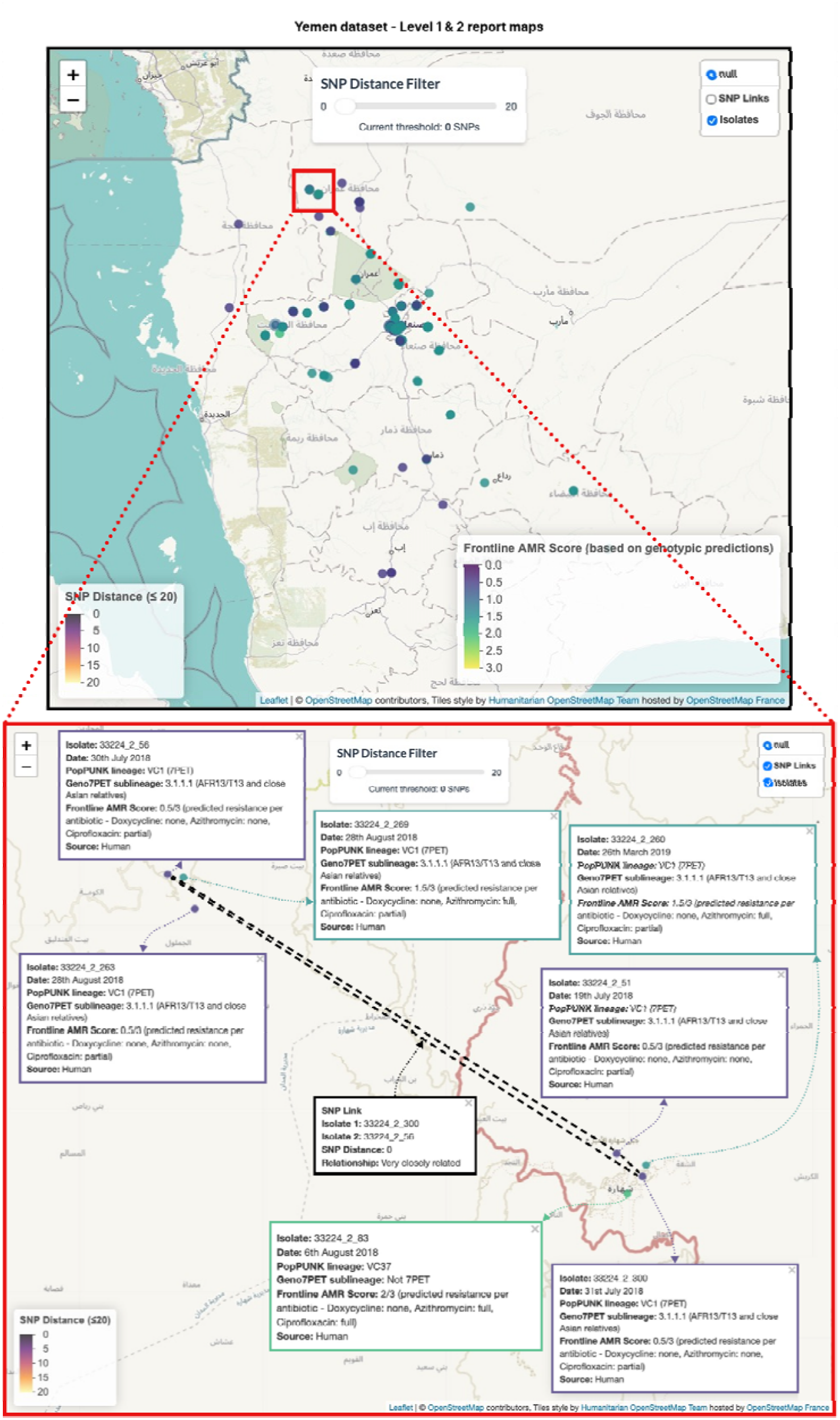
Visual representation of AMR phenotypes in the Yemen dataset produced by VibReport Level 1 and 2 reports. This figure shows a zoomed-in, simplified example of the interactive map which VibReport produces for this dataset, highlighting the information a user can access by clicking on isolates or SNP links. The SNP links in this example are illustrative.

Since antibiotic susceptibility test (AST) results can be affected by experimental variation, VibReport includes an AMR phenotype-genotype concordance check, which reports potential discordance between AMR phenotype/genotype results to users (see Methods and Text S1 for details). The concordance check scored 999 of 1,267 phenotype-genotype pairs (78.8%) across 225 isolates as concordant. Of the discordant pairs; 27 showed phenotype-only resistance, 44 showed genotype-only resistance, and 197 showed a partial discordance with intermediate genotype calls. A further 279 pairs could not be assessed because no matching genotype data was available for the reported agents. These discordances are consistent with the original study, some of which were attributed to unreliable AST assay conditions ^68^. VibReport recapitulates this observation, flagging ten doxycycline-resistant and two tetracycline-resistant isolates as displaying phenotypic resistance only. These results emphasise the utility of the concordance check for comparing laboratory AST results with phenotypic predictions.

#### Example 3 – Automated lineage disambiguation and genomic pattern contextualisation

VibReport can address two specific challenges in interpreting genomic data that can arise in real-world surveillance: the need to disambiguate uncertain lineage assignments across diverse datasets using systematic approaches, and the need to distinguish genetic sequence differences which are due to biological variation, from those which are a result of technical artefacts or sequencing methods used during data generation.

A recent study sequenced archived *V. cholerae* isolates from four countries in Africa, collected between 2010 and 2024, including isolates from clinical and environmental sources (Table 1; ^70^). These isolates were sequenced using Oxford Nanopore WGS, and the authors used Pathogenwatch for PopPUNK lineage assignment, AMR profiling, and phylogenetic contextualisation. We generated report cards for the 67 *V. cholerae* isolates from this dataset which had passed the study’s quality control thresholds (Files S2-5). VibReport determined that 37 of these isolates (55.2%) met the GTFCC definition for epidemic cholera, triggering a public health concern notification (Figure 3(a)). Thirty isolates did not meet the GTFCC definition. Three were assigned to PopPUNK cluster 1, indicating they belong to 7PET, but had incomplete *ctxAB* genes and were highlighted for further investigation. Given that these isolates are part of the 7PET lineage, they may still be highly infectious even if they are predicted to have incomplete *ctxAB* genes – therefore VibReport classifies them as ‘potential isolates of concern’ (Figure 3(a)). Of the remaining 27 isolates which did not meet the GTFCC definition, Pathogenwatch assigned 24 isolates to its current ‘novel’ PopPUNK cluster VC1870, with a further two assigned to VC995 and one to VC506. This was consistent with the original report ^70^.

**Figure 3.**
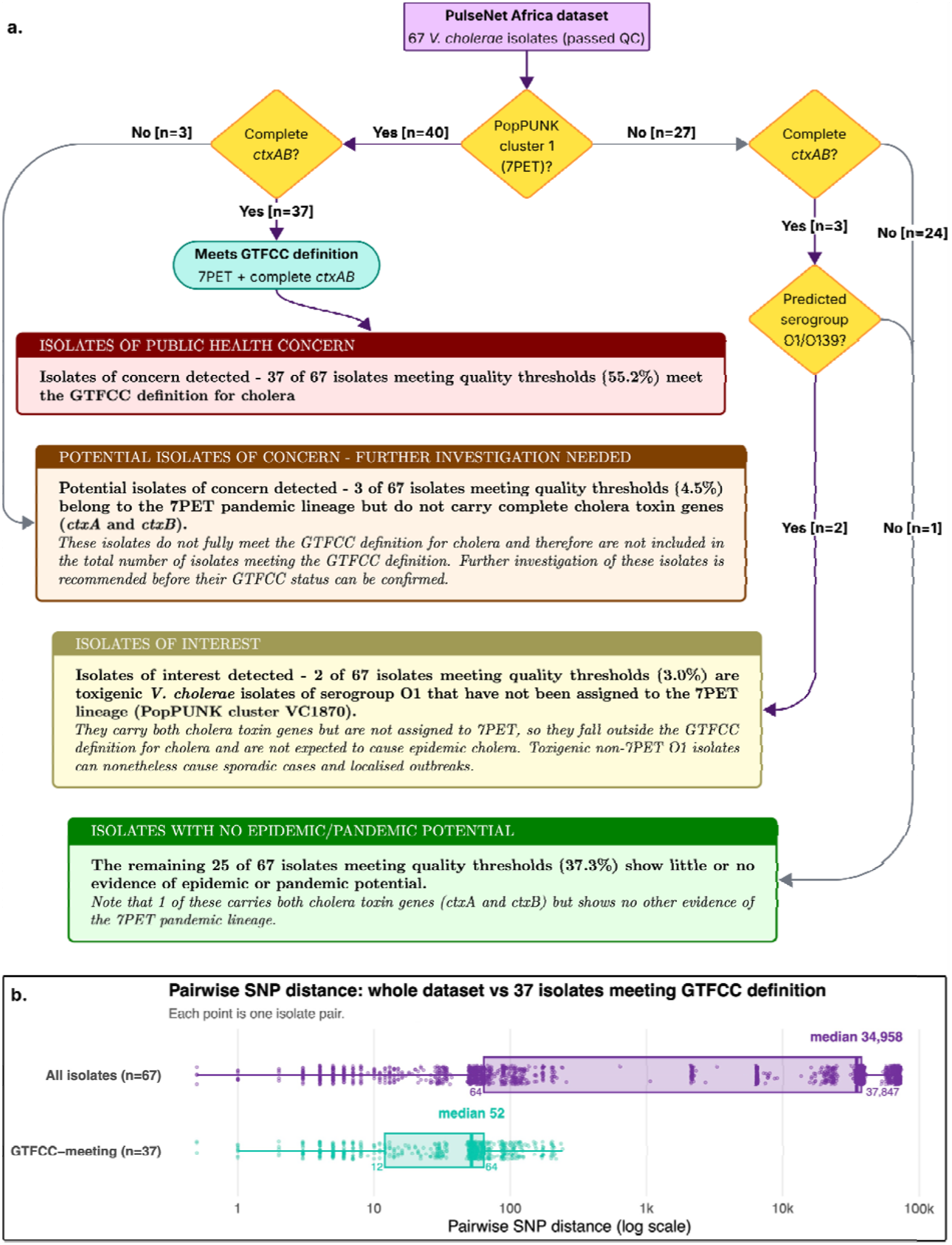
(a): Flowchart outlining each of the steps involved in the lineage disambiguation process for the PulseNet Africa dataset, ultimately resulting in 37 isolates being classified as ‘Isolates of Public Health Concern’ due to them meeting the GTFCC definition criteria, and the remaining 30 isolates being assessed based on their PopPUNK clustering, presence/incompleteness/absence of *ctxAB* genes, and other supporting evidence markers. (b): Plot outlining how pairwise SNP distances collapse when the dataset is restricted to isolates meeting the GTFCC definition for cholera. Each point represents one isolate pair; boxes show the interquartile range (IQR) and the vertical line represents the median, on a log_10_ axis. Across all 67 PulseNet Africa isolates passing quality thresholds, pairwise diversity is very high (median 34,958 SNPs; IQR 64-37,847), reflecting the datasets multi-lineage composition spanning clinical and environmental sources across four countries. Restricting to the 37 isolates meeting the GTFCC definition (7PET lineage [PopPUNK cluster VC1] with complete *ctxAB* genes) reduces median pairwise diversity to 52 SNPs (IQR 12-64). Within this group, 3 isolates are genetically identical (0 SNPs) to at least one other and 21 differ by 1-5 SNPs from at least one other. Distances of 0 SNPs are plotted at 0.5 to accommodate the log axis. This plot is not produced in reports.

In their paper, Foster-Nyarko *et al*. noted that ‘novel’ PopPUNK cluster assignments require careful interpretation, as this designation may reflect either a genuinely novel lineage or the influence of potential sequencing errors on PopPUNK’s clustering algorithm, which can occur when older ONT sequencing chemistries are used ^70^. Foster-Nyarko *et al*. resolved such cases manually, by constructing custom Pathogenwatch collections incorporating contextual isolates from a reference global collection, then inspecting the resulting phylogenetic placements to determine the true lineage affiliations of the flagged isolates ^70^. In contrast, VibReport automates this disambiguation of uncertain lineage assignments by applying a tiered confidence-scoring framework to such isolates, particularly to distinguish 7PET isolates from non-7PET isolates (see Methods and Text S1 for details).

Level 2 reports highlight ‘novel’ assignments in the ‘Samples with Uncertain Lineage Assignment’ panel, containing PopPUNK clusters, the supporting 7PET markers detected, and classifies samples into one of four tiers based on supporting evidence (File S4). The majority of the VC1870 isolates carried no supporting 7PET markers (no pandemic ST, no O1/O139 serogroup, no complete *ctxAB* genes) and were classified as ‘Non-7PET’ (see Table S3: Scenario N). Three isolates assigned to VC1870 carried complete *ctxAB* genes, of which two isolates were also predicted to be serogroup O1 and therefore classified as ‘isolates of interest’ (Figure 3(a)) (see Table S3: Scenario L). This notification highlights the same public health information outlined in the China example, regarding the potential for localised outbreaks to arise from circulation of toxigenic non-7PET O1 *V. cholerae*. The third VC1870 isolate carrying *ctxAB* was not predicted to be serogroup O1/O139 and was classified as non-7PET due to a lack of supporting evidence, resulting in a ‘Low’ confidence category assignment (see Table S3: Scenario M). This isolate is, however, mentioned briefly in the banner outlining the total number of isolates with no epidemic/pandemic potential (Figure 3(a)). Figure 3(a) summarises this cautious automated disambiguation approach, and how it produces results which are consistent with Foster-Nyarko *et al*.’s manual analysis ^70^.

VibReport also highlights the SNP distances between isolates in this dataset. Across all 67 isolates, the overall pairwise genetic diversity is very high (median: 34,958 SNPs; IQR: 64-37,847 SNPs), consistent with the dataset containing isolates spanning multiple lineages/sublineages, from both clinical and environmental sources in four countries, over 14 years. When restricted to the 37 7PET isolates meeting the GTFCC definition, however, diversity collapses considerably: median pairwise diversity falls to 52 SNPs (IQR: 12-64 SNPs) (Figure 3(b)). VibReport presents these results in the Level 3 reports (File S3), allowing the user to distinguish between dataset-level diversity driven by multi-lineage composition and the finer-scale genomic relationships within the 7PET isolates.

The Zambia dataset (Table 1; ^71^) comprises 32 *V. cholerae* genomes sequenced using the ONT MinION platform with the R9.4.1 flow cell chemistry. All 32 isolates passed VibReport’s Phase 1 assembly-metric quality assessment (which evaluates N_50_ contiguity, contig count, genome length, and GC content) (Figure 4(a)), Phase 2 dataset quality score calculation, and Phase 3 GTFCC assessment (see Methods and Text S1 for details), confirmed that all isolates met the GTFCC definition for epidemic cholera, fully consistent with Ng’ombe *et al.*’s findings ^71^. VibReport’s 7PET SNP distance check, however, identified that 98.2% of pairwise comparisons between the 32 7PET isolates exceed the ≥ 104 SNP threshold (see Methods and Text S1 for justification of 104 SNP threshold for flagging 7PET isolates) (median: 1,136 SNPs; IQR: 1,035-1,247), a pattern consistent with a mix of assembly methodologies, the specific analytical framework used, and characteristics associated with the older R9.4.1 chemistry – and one not detectable from assembly metrics alone. VibReport highlights this pattern across its report tiers, advising contextualised interpretation of genetic relationship findings (Figure 4(b) and (c)). Ng’ombe *et al*. independently arrived at the same consideration and addressed it through a transparent, conservative, and well-justified ONT-specific filtering protocol – selecting only shared, validated SNP positions and excluding indels – that successfully resolved the sublineage-level phylogenetic signal ^71^.

**Figure 4:**
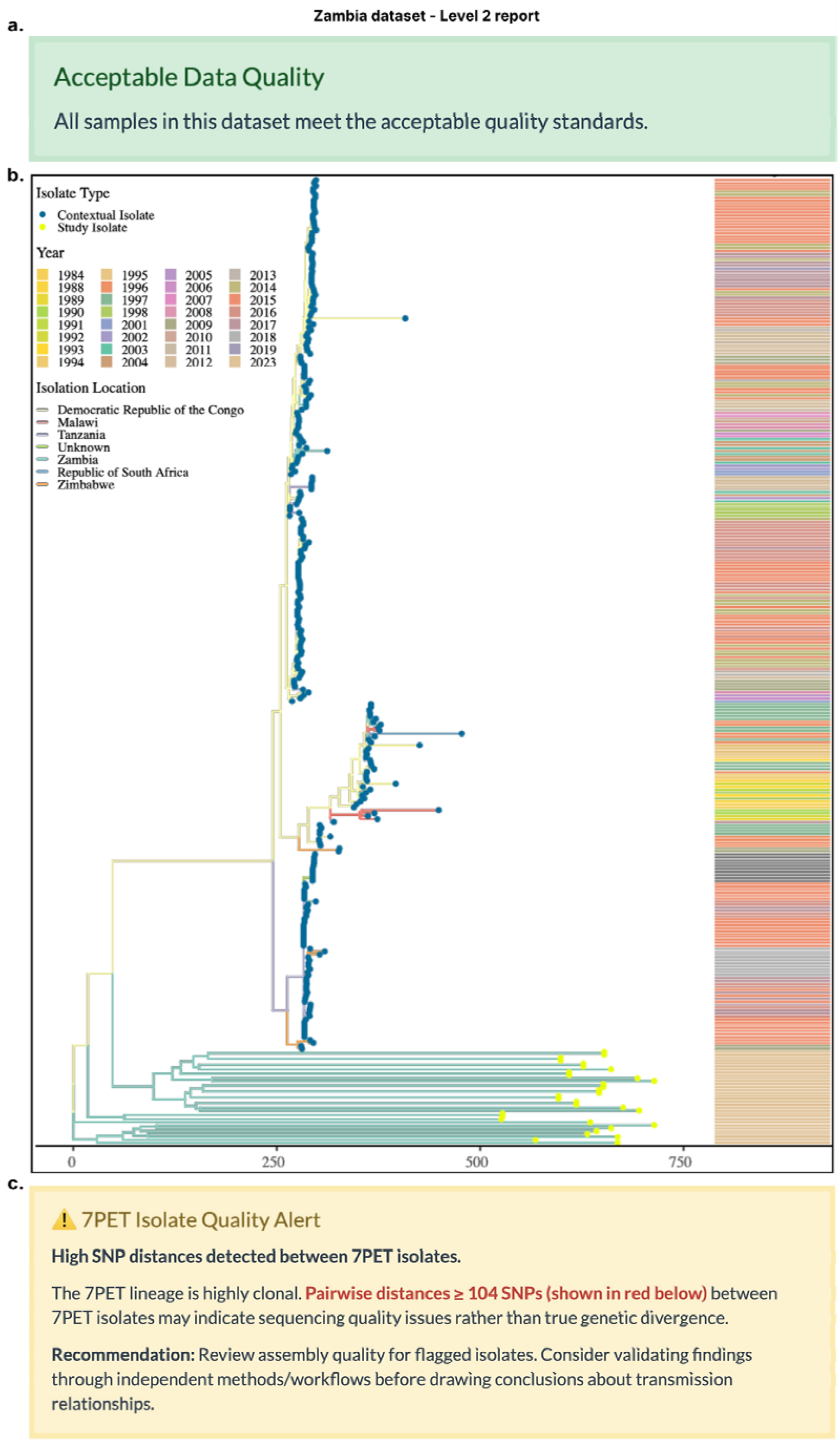
Example of what the 7PET SNP-distance check looks like in a mid-level report. (a): All isolates in this dataset passed VibReport’s initial quality assessment (green banner) and were determined to meet the GTFCC definition for epidemic cholera. (b): a neighbour-joining phylogeny places study isolates (yellow tips) among contextual isolates (blue tips), with branches coloured by isolation location and the adjacent column denoting collection year (see legend). (c): The 7PET SNP-distance check nonetheless flagged elevated pairwise distances between isolates (amber banner), prompting advice to interpret genetic relationship findings with caution.

Together, these examples demonstrate how VibReport addresses challenges presented by real-world sequencing data, identifies isolates meeting the GTFCC definition for epidemic cholera with confidence, contextualises genomic patterns that can arise from a variety of assembly frameworks and analytical workflows, and presents findings accessibly to decision-makers. Both examples also underline the growing importance of ONT-based WGS as a powerful, portable, and increasingly adopted platform for real-time cholera surveillance in endemic settings and illustrate VibReport’s capacity to deliver consistent value in scenarios where genomic data need to be interpreted.

## Discussion

Where pathogen genomic surveillance was once limited principally by the cost of sequencing, it is increasingly limited by the interpretation of the sequencing product – a constraint with direct bearing on 2030 elimination targets which depend on genomic evidence reaching the people who must act on it ^6,33,72^. Genomic definitions are increasingly being incorporated into infectious disease control vocabulary, with a particular spotlight on cholera control through GTFCC genomic definitions ^36,37,55^, presenting a unique opportunity to use genomic reporting to support data-driven public health decision-making for cholera control. Definitions provide a clear framework in which isolates, and their relative potential risk to public health, can be assessed. This fact, combined with recognised and persistent gaps in cholera genomic surveillance infrastructure ^6,24,73^, and the well-documented challenges encountered in low- and middle-income countries (LMICs) where cholera burden is greatest ^74–76^, motivated the development of VibReport. This tool provides all practitioners with a straightforward mechanism to collate, analyse, and present cholera genomic data to decision-makers across varying levels of seniority, while simultaneously improving accessibility and lowering barriers to using genomic analyses for decision-making. Structured assessments of genomic data quality, and which determine if isolates meet the GTFCC definition for epidemic cholera (see Methods, Text S1), ensure that report card notifications are grounded in accurate genomic data, thereby reducing the risk of misreporting ^30^.

Translating microbial genomic results into actionable report cards requires a specialised skill set, spanning data interpretation and effective communication across written, verbal, and visual formats. Reports must be designed clearly and consistently with the end user in mind ^30–32^. This point has been reflected in WHO guidance documents for the effective utilisation of pathogen genomic data for public health decision-making ^11,77^. A central design principle of VibReport is the recognition that genomic surveillance data must be communicated in different ways, to different audiences (Table 1). To this end, VibReport generates four distinct report card formats. The Level 1 report caters to bioinformaticians and lab scientists who perform the groundwork of data generation and analysis; these individuals require comprehensive, interrogable outputs including interactive heatmaps, filterable tables, phylogenetic trees, and geographic maps with SNP-distance overlays. The Level 2 report is designed for laboratory directors and senior scientists who oversee analytical pipelines, and need reports which balance technical detail with automated summaries. The Level 3 report targets public health decision-makers such as ministers and policy-makers, presenting key findings in a professional format with actionable language, and including technical details as supplementary information. Lastly, the Executive Summary report distils the most crucial findings – the GTFCC assessment outcome, Frontline AMR Scores, and genetic diversity across isolates meeting the definition – into a concise, single-page document designed for rapid review in time-sensitive situations (i.e. potential epidemic cholera outbreaks). These audience tiers align broadly with levels of seniority in clinical and public health laboratories which use pathogen genomics, converging on proposed ‘optimised’ WGS-based reporting templates, and moving the field towards ‘unified’ reporting of WGS results for cholera ^30–32^.

Our report card formats were informed by consultation and engagement with senior figures experienced in presenting genomic analyses – for *V. cholerae* and other pathogens – to government officials, policy-makers, and public health decision-makers. Several of these stakeholders are actively involved in national and regional cholera control programmes, and have first-hand understanding of the complexities surrounding cholera genomic data generation, analysis, and presentation of findings to decision-makers. Additionally, discussions were held with participants during the Vibriowatch and Cholera Genomics Courses delivered in Zambia (February 2025), Malaysia (December 2025), and Morocco (July 2026) as part of the Gates Foundation-funded VibriowatchNet project. These participants came from a wide range of countries and professional backgrounds, and included practitioners involved in public health in their respective countries, most of whom with interests in cholera control and elimination. As individuals who represent the target VibReport users, their perspectives shaped the design of the application and its outputs.

VibReport is fully open-access and freely available for download and local use (see “Data Sharing”, File S1, GitHub [https://github.com/sanger-pathogens/VibReport], and FigShare [<u>10.6084/m9.figshare.35206582</u>]). An online instance will be available at [https://vibreport.vibriowatch.sanger.ac.uk]. The development, availability, and maintenance of the app – and its accompanying documentation – complies with software development standards set out by the Public Health Alliance for Genomic Epidemiology (PHA4GE), enhancing VibReport’s quality, reliability, and sustainability ^78^. The open-access nature of the VibReport code means that users are not forced to use predetermined report formats; the R Markdown files which generate each report format can be edited. This adaptability allows users to modify VibReport to fit their own laboratory workflows, alter report text, adjust QC thresholds, or even restructure entire report sections – VibReport can evolve alongside the needs of the communities that it serves.

VibReport currently processes output files from the Pathogenwatch platform. Users who generate results using other bioinformatics pipelines could also use VibReport, if they format their data to match the expected input file structure (Table S2). VibReport does not, at this moment, support direct integration with laboratory information management systems (LIMS), and because VibReport was created for transparent communication and facilitating the interpretation of genome data, it does not aim to substitute for expert analysis in the fields of phylogeny, epidemiology and laboratory investigation. While VibReport is not a panacea, it fills important and demonstrable gaps in the cholera genomic reporting landscape.

The economic burden of cholera in Africa alone has been estimated at approximately US$1 billion annually with an estimated societal cost exceeding US$1,000 per case ^79^. These figures reflect the scale of resources that a confirmed cholera outbreak can mobilise: from treatment infrastructure and vaccination campaigns, to international notification obligations and implications for a country’s cholera-free status ^55,80^. The decision to invoke such a response should be informed by data on the relative risk posed by *V. cholerae* to public health ^48,64^. Lowering the barrier to genomics in cholera-impacted regions is not simply a technical objective – this is a prerequisite for effective disease control in communities that are most affected by this disease ^6,24,81^. VibReport contributes to addressing these challenges by automating the translation of complex genomic outputs into structured and interpretable reports, with potential to inform outbreak responses, AMR policies, and aid elimination efforts by supporting cholera-free status verification under the GTFCC Roadmap ^38,55^. At a time when cholera and other disease outbreaks are increasing in frequency and geographic extent – exacerbated by climate change, conflict-enabled population displacements, and the erosion of water and sanitation infrastructures ^44,74,82–85^ – the need for tools that democratise access to genomic epidemiology, and translate it into actionable intelligence for designing rational, targeted approaches to disease control and elimination, has never been more crucial. We hope that VibReport will serve as a useful resource for the cholera genomics community and beyond.

## Methods

VibReport is an open-source R-based Shiny application, written in R-v4.6.1 (2025-06-24) under the Shiny-v1.14.0 web application framework ^60,86^. Aspects of late-stage code development, tidying, and review were carried out using Claude Opus 5 (Anthropic) ^87^. VibReport is available to download from the supplementary materials (File S1), on GitHub [https://github.com/sanger-pathogens/VibReport] and on FigShare [DOI: <u>10.6084/m9.figshare.35206582</u>]. A list of packages required by the app is available in Table S1. VibReport will be publicly available as an online R Shiny instance [https://vibreport.vibriowatch.sanger.ac.uk], hosted on Wellcome Sanger Institute servers. No data uploaded to VibReport are saved by the server – a tool feature designed with data privacy in mind (see Text S1 for more information on data privacy).

An exhaustive explanation of how VibReport operates is available in Text S1, and a user manual outlining necessary analyses and data preparation steps is available in Text S2 and on GitHub [https://github.com/sanger-pathogens/VibReport/blob/main/docs/Text_S2_VibReport_User_Handbook.pdf]. Briefly, users upload *V. cholerae* genomes to Pathogenwatch (last tested on v92) [https://pathogen.watch], generate the necessary output files from both the users’ ‘analysis isolate’ collection and the Pathogenwatch-identified closest relatives of their isolates saved as a contextual collection (Table S2; these files collectively include lineage assignments, MLST, virulence and AMR gene/mutation predictions, AMR phenotype predictions, serogroup predictions, phylogenetic trees, and SNP distances between isolates in their *V. cholerae* core genomic regions), and load them into VibReport. Four report types can be produced (Table 1; Figure 1(a) and (b)). Level 1 and Level 2 reports are generated as HTML documents by htmltools-v0.5.9, and the Level 3 and Executive Summary reports are produced as PDFs using LaTeX and tinytex-v0.60 ^88,89^.

### Executive Summary reports

Executive Summary reports are one-page LaTeX-formatted PDF documents modelled in part on the format used by the UK Scientific Advisory Group for Emergencies (SAGE) for COVID-19 briefing documents presented during the pandemic (Figure 1(b.4)) ^90^. These reports are designed for ministers and senior public health officials who require concise, immediate, actionable information, focusing specifically on isolates which meet the GTFCC definition for epidemic cholera and presenting key virulence, AMR and genetic relatedness findings concisely.

### Level 3 reports

Level 3 reports are multi-page PDF documents intended for public health decision-makers who may not have a background in genomics or infectious disease biology (Figure 1(b.3)). Similar to Executive Summary reports, Level 3 reports begin with a prominent alert – framed in red – whenever *V. cholerae* isolates meeting the GTFCC definition for epidemic cholera are detected (Figure 3). This immediately draws a reader’s attention to the presence of isolates of potential public health concern. Level 3 reports are structured into two sections: Section 1 presents key genomic findings followed by an optional ‘Background and Context’ paragraph written by the report preparer; a map displaying isolate origins and respective AMR statuses (Figure 1(b.3)); an automatically-generated ‘Implications of Findings’; and an optional ‘Interpretation and Conclusions’ section written by the user. Section 2 provides supplementary information and references, including details of how VibReport performed; (a) data quality assessment methodology, (b) frontline AMR and virulence gene profile classification and stratification (see below), and (c) the *in silico* public health assessment mechanism.

*V. cholerae* are assigned a “Frontline AMR Score”, an objective 0-3 value calculated from predicted resistance to the three WHO/GTFCC-recommended frontline antibiotics for cholera treatment – doxycycline, azithromycin, and ciprofloxacin ^91^. Each antibiotic contributes 1 point where full resistance is predicted and 0.5 points where partial (intermediate) resistance is predicted, giving seven possible scores from 0 to 3 in 0.5 increments, where a higher score indicates that fewer frontline treatment options are predicted to remain. The scoring system presented is a simple, readily interpretable stratification framework used internally by VibReport, rather than being a recognised – however more technical – method for AMR stratification used by the WHO or the GTFCC. Therefore users are advised to cross-check isolate AMR profiles with other commonly-used stratification systems. Scores are reported consistently on a single continuous colour gradient throughout the maps and visualisations in each report (Figure 1(b.), Figure 2), alongside a per-isolate breakdown of which antibiotics drive each score; isolates lacking genotype data are shown in grey rather than scored. Scores are calculated solely from Pathogenwatch phenotypic predictions; phenotypic AST data, where provided by the user (Text S2), do not substitute for them. In recognition of potential experimental error which may arise when carrying out AST in the laboratory, these data are instead used in an AMR phenotype-genotype concordance check, built in to the Level 1 report (and translated into sentence format in the Level 2 report), so that users can compare their AMR phenotype results with Pathogenwatch phenotypic predictions. Phylogenetic trees are excluded from Executive Summary and Level 3 reports to avoid confusing non-expert audiences. Instead, genomic relationships are conveyed through pairwise SNP (the meaning of which is outlined briefly in the Executive Summary report) distances, to report on instances when closely-related *V. cholerae* have been identified, and simultaneously to minimise the risk of distantly-related bacteria (e.g., non-7PET *V. cholerae*) causing confusion (Figure 1(b)).

### Level 2 reports

Level 2 reports are interactive HTML documents designed for laboratory directors and equivalent knowledge users – individuals familiar with *V. cholerae* genomics and bacteriology, but who do not need to examine the exhaustive detail of every analysis (Figure 1(b.2)). Level 2 reports combine VibReport text-based summaries with the granular interactivity of the Level 1 report (see below). These reports include QC plots, interactive virulence and AMR profile heatmaps (Figure 1(b.2)), an annotated phylogenetic tree containing both the user’s analysis isolates and contextual genomes (Figure 4(b.)), and an interactive map coloured by Frontline AMR Scores (Figure 2). The map features SNP links – dashed lines connecting closely related isolate pairs (≤ 20 SNPs in Pathogenwatch’s *V. cholerae* core genomic regions ^107^) – with an adjustable slider for filtering by SNP distance (Figure 2; see Text S1 and ref. ^92^ for justification). Collapsible tables allow for access to underlying raw data as required by the user.

### Level 1 reports

Level 1 reports are comprehensive and interactive HTML documents, intended for genomics and microbiology practitioners performing experimental or bioinformatic analyses (Figure 1(b.1)). These reports contain all elements present in the Level 2 report as well as more detailed explanations of methodologies and additional analyses: an Isolate Collection Timeline displaying the temporal distribution of isolates by Frontline AMR Score; a fully-expanded assembly statistics table with colour-coded quality indicators across four key QC metrics; interactive score matrix displaying normalised pairwise SNP differences across all isolates; and data on AMR-associated genes and SNPs. Importantly, the Level 1 report presents data with no automated text-based summary generation – there is no ‘Summary of Key Genomic Findings’ or ‘Implications of Findings’ sections – allowing practitioners to analyse results and draw their own conclusions.

The conditional arguments built into the tool which allow it to present genomic analyses in plain language are central to VibReport’s design. Rather than requiring users to interpret raw data tables to draw conclusions, VibReport programmatically evaluates uploaded data and prints natural language sentences into the body of the Level 2, 3, and Executive Summary reports. It is important to state that Large Language Models (LLMs) and other AI tools are not used by VibReport. Sentence generation is achieved through inline code evaluation within R Markdown templates, where conditional logic embedded in code chunks evaluates data, computes summary statistics, and outputs grammatically correct prose via `cat()` and `glue()` statements into sections marked with `results=’asis’`. As a result, the reporting template structures are fixed, but still maintain flexibility to adapt to different datasets. A detailed description is included in Text S1.

### Assessments of data quality and of satisfying GTFCC definitions for epidemic cholera

Crucial to the cholera-specific reports generated by VibReport are the QC measures underpinning them, aligned to Pathogenwatch QC criteria ^107^. These measures form the cornerstone of the subsequent assessment of the data against the GTFCC definition for cholera. VibReport implements a three-phase data quality assessment and public health notification workflow (Figure 5) in the Level 2, 3, and Executive Summary reports. In Phase 1, N_50_ contiguity, number of contigs, genome length, and GC content for all isolates are evaluated against assembly quality metric thresholds derived from the analysis of thousands of *V. cholerae* genomes in Pathogenwatch ^107^ (thresholds for each metric are defined in Text S1). VibReport deems any isolate for which three or more of these metrics falls outside acceptable ranges as unreliable, and excludes it from subsequent assessment against the GTFCC definition for cholera. Excluded isolates are listed in the Level 2 and Level 3 reports with a suggestion that they be validated using external methods or workflows, but these isolates remain included in descriptive dataset-wide analyses such as AMR profiling, virulence characterisation, plasmid detection, and overall genetic diversity.

**Figure 5:**
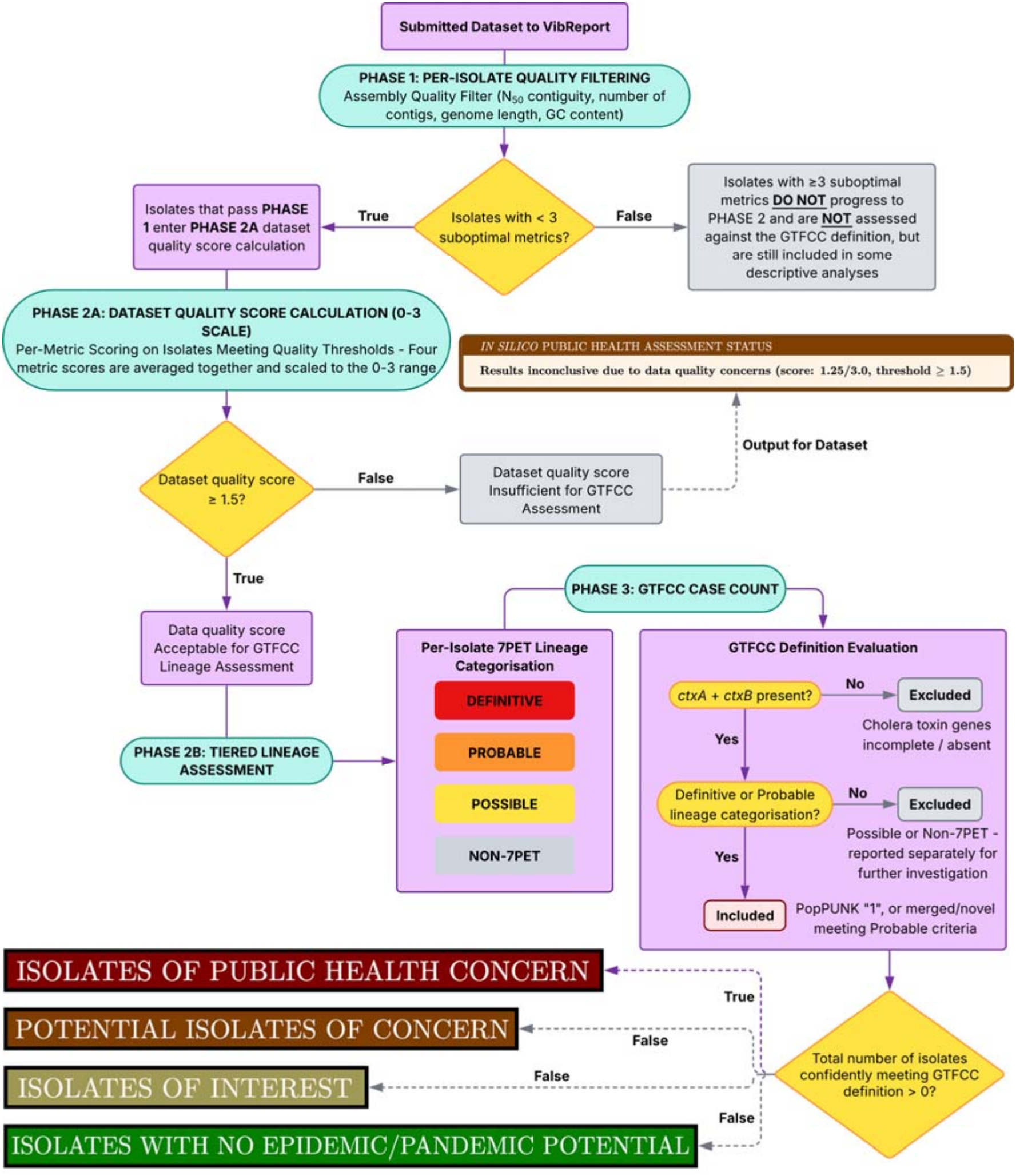
Flowchart outlining QC procedures and GTFCC count inclusion criteria carried out on datasets uploaded to VibReport prior to report generation. Data flows through three sequential phases: Phase 1 applies a per-isolate assembly-quality filter (N_50_ contiguity, contig count, genome length, GC content); isolates with ≥ 3 suboptimal metrics are withheld from GTFCC assessment but retained for some descriptive analyses. Phase 2A computes a dataset quality score (0-3 scale) by averaging the four per-metric scores across isolates meeting quality thresholds; datasets scoring < 1.5 are deemed insufficient for GTFCC assessment and return an inconclusive result. Phase 2B assigns each isolate a tiered 7PET lineage categorisation (Definitive, Probable, Possible, or Non-7PET) based on PopPUNK clustering and supporting evidence markers for 7PET lineage. Phase 3 evaluates each isolate against the GTFCC definition: isolates lacking complete cholera toxin genes (*ctxA* + *ctxB*) are excluded, as are those of Possible or Non-7PET categorisation (reported separately for further investigation), while Definitive or Probable isolates with complete *ctxAB* are included in the GTFCC count. The dataset-level in silico public health assessment is then determined: an inconclusive status where data quality is insufficient, an isolates-of-concern alert where one or more isolates confidently meet the GTFCC definition, a potential isolates-of-concern alert where one half of the definition’s key criteria are unconfirmed (either incomplete/missing *ctxAB* genes, or *ctxAB* present plus strong supporting evidence but uncertain lineage assignment), an isolates-of-interest alert where isolates that are toxigenic and of an epidemic-associated serogroup, but confidently outside 7PET, or finally a no-epidemic-potential result where none do. Yellow diamonds denote decision points.

In Phase 2A, an overall dataset quality score is calculated across isolates which meet or exceed quality threshold cut-offs (Figure 5). This dataset-level quality score is calculated as follows: Each assembly quality metrics is assigned a value per isolate; optimal (weighted 1.0), acceptable (weighted 0.5), or suboptimal (weighted 0.0) – for contig number, for example, these thresholds are ≤ 700, 700-800, and > 800 respectively. Weights for each metric are then summed and divided by the total number of isolates assessed, giving a value of between 0 and 1 for each metric. The mean of the four metric-specific scores is then calculated and multiplied by 3 to produce a composite score on a 0-3 scale, which is reported in three bands (≥ 2.0, quality thresholds met; 1.5-2.0, thresholds met but findings to be interpreted with caution; < 1.5, thresholds not met and findings potentially unreliable). A minimum overall dataset quality score of ≥ 1.5 is required before VibReport will evaluate isolates against the GTFCC definition for cholera (a more detailed explanation is provided in Text S1). If the dataset score falls below the quality threshold, the GTFCC assessment is not performed and a warning notification is displayed in the final report stating “Results inconclusive due to data quality concerns” (Figure 5). Where assembly statistics are not supplied, no score is calculated and the report states that the assessment could not be performed.

For datasets that pass the quality threshold, VibReport evaluates isolates that meet quality thresholds against the GTFCC definition for cholera, which requires both assignment to the 7PET pandemic lineage and the presence of complete cholera toxin genes (*ctxA* and *ctxB*). These two requirements are assessed independently. Lineage assignment is performed using PopPUNK clustering within Pathogenwatch ^93^, where an assignment to cluster VC1 represents a definitive 7PET identification ^107^. However, in rare cases *V. cholerae* genome assemblies may produce merged PopPUNK clusters (e.g. 1_823_923) or novel cluster assignments (the current ‘novel’ PopPUNK cluster in *V. cholerae* is 1870 ^107^), complicating lineage determination. To address this, VibReport employs a tiered classification system in Phase 2B (Figure 5). A confidence score (0-100) is calculated for each isolate based on its lineage assignment and its supporting 7PET evidence markers (complete *ctxAB* genes, O1/O139 serogroup prediction, and ST69/ST515 sequence type) (Table S3). From this it determines which of the following categories applies; Isolates are categorised as ‘definitive’ if they are unambiguously assigned to cluster VC1; ‘probable’ if they are assigned to a merged PopPUNK cluster containing “1” with a ‘Moderate’ or higher confidence score, or if they are assigned to a novel PopPUNK cluster carrying all three supporting 7PET evidence markers; ‘possible’ if they are assigned to a merged cluster containing “1” with a confidence score below ‘Moderate’ level, or assigned to a novel cluster carrying only two of the three markers; or ‘non-7PET’ if the isolate has been assigned to a novel cluster carrying one or fewer markers, or otherwise has no connection to PopPUNK cluster VC1. The lineage category is then combined with the *ctxAB* result in Phase 3. Definitive and probable cases are included in the GTFCC total provided they carry complete *ctxAB* genes; possible cases are always reported separately and never contribute to the total. Because the two halves of the definition are assessed separately, an isolate assigned definitively to VC1 but lacking complete *ctxAB* genes is likewise not counted (see Text S1). Table S3 provides an overview of these relationships and outlines all possible outcomes for each combination of lineage assignment and supporting evidence. Isolates that do not meet the GTFCC definition are listed separately, with a recommendation for further investigation.

The public health concern alert that appears on the front page of the Level 3 and Executive Summary reports is triggered only when dataset quality score is ≥ 1.5, and at least one isolate meets the quality thresholds and the GTFCC definition for epidemic cholera. Under these circumstances, VibReport classifies isolate(s) as being of public health concern. Remaining isolates are apportioned, in descending order of public health priority, into ‘potential isolates of concern’ (one half of the definition’s key criteria unconfirmed), ‘isolates of interest’ (toxigenic and of an epidemic-associated serogroup, but confidently not a member of 7PET), and ‘isolates with no epidemic/pandemic potential’ (Figure 3). The criteria for each condition are given in Text S1. These four categories account for every isolate meeting quality thresholds, and each is reported only where such isolates are present. The Level 3 report presents each as a separate banner, whereas the Executive Summary carries a single banner headed by the highest-priority category present.

As an additional QC measure in Phase 3, VibReport performs a 7PET lineage SNP distance check across all report types. Given that the 7PET lineage is highly clonal, pairwise SNP distances ≥ 104 (see Text S1 and File S6 for justification of threshold) between 7PET isolates may indicate potential sequencing errors rather than true genetic divergence ^94–96^. VibReport generates a SNP distance matrix for 7PET isolates (PopPUNK cluster 1, or merged PopPUNK cluster containing “1”) in the dataset, identifies any pairs that exceed this threshold, and recommends that assembly quality for such isolates be reviewed, as well as that findings are validated through independent methods or workflows before conclusions about transmission relationships are drawn (Figure 4(c)). This check only identifies isolates, and does not remove them from any analysis or assessment.

## Acknowledgements

We thank Ewan Harrison, Matthew Holden, and Josefina Campos for helpful discussions throughout the iterative process of designing these report cards, as well as the participants on the Vibriowatch and Cholera Genomics Courses run in Zambia (Feb 2025), Malaysia (Dec 2025), and Morocco (Jul 2026) for helpful discussions. We thank the Centre for Genomic Pathogen Surveillance for their continued development of Pathogenwatch. We thank PaM Informatics, particularly Tim Stickland, for technical support and for the management of the web-hosted instance of VibReport.

## Data sharing and code availability

Many of the *V. cholerae* genome assemblies used to produce the reports described in this manuscript are collated in Pathogenwatch. The remaining genome collections not available in Pathogenwatch are available in File S7. Direct links to the relevant Pathogenwatch collections are listed in Table 2. The VibReport code is available under an MIT licence, and is available to download from File S1 and from GitHub [https://github.com/sanger-pathogens/VibReport]. All other supplementary data and text are available alongside the manuscript or on FigShare [DOI: <u>10.6084/m9.figshare.35206582</u>]. The VibReport web-hosted instance will be available at: [https://vibreport.vibriowatch.sanger.ac.uk].

## Author contributions

EPN, AC, JM, NRT, MJD conceived of the study. EPN designed, wrote, and tested the VibReport code. EPN, MK, AC, JM, LB, DM, HN, CCL, CC, NRT, and MJD interpreted the data, contributed to revising the VibReport structures, and were involved in investigations. EPN, GvdS, FL, and KP deployed the online instance of VibReport. NRT, AC, and MJD secured funding. EPN and MJD wrote the first draft of the manuscript. All authors contributed to the revision of the manuscript draft. EPN and MJD accessed the publicly-available sequencing data and published metadata on which the exemplar analyses were based. All authors had access to the data reported, and had final responsibility for the decision to submit for publication.

## Ethics statement

This work used publicly-available bacterial genomic data and isolate metadata from published papers, sources for which are cited in the manuscript. Ethical approval was therefore not required.

