## Supplementary Materials for "Automated genomic surveillance report cards to enable pathogen control and elimination exemplified by cholera"

These supplementary materials include:

- Text S1: Detailed guide to VibReport (this document)
- Text S2: VibReport User Handbook (.pdf)
- Figure S1: Contrasting Public Health notifications as depicted in Example 1 (this document)
- Table S1: Packages needed for VibReport (this document)
- Table S2: Pathogenwatch output files required by VibReport (this document)
- Table S3: Scenarios for VibReport confidence scoring system (.xlsx)
- File S1: Archive of VibReport code (.zip)
- File S2: Example Executive Summary reports (.zip)
- File S3: Example Level 3 reports (.zip)
- File S4: Example Level 2 reports (.zip)
- File S5: Example Level 1 reports (.zip)
- File S6: Analysis to determine cut-off 7PET SNP distance and code for plot in Figure 5 (.zip)
- File S7: Genome sequences required for example collections but not present in Pathogenwatch, and Pathogenwatch output files used for example collections (.zip)
- File S8: Analysis of VibReport privacy checks (.zip)

Additional materials available in Figshare (https://dx.doi.org/10.6084/m9.figshare.35206582)

### Text S1: Detailed guide to VibReport.

#### *Introduction*

VibReport, written in R-v4.6.1 (2025-06-24) with the Shiny-v1.14.0 package, is an automated, *Vibrio cholerae*-specific genomic report card generator. To use VibReport, users carry out an analysis of *V. cholerae* genomic data using the Pathogenwatch platform (last tested on v92). VibReport generates four audience-specific reports in either HTML or PDF format, as appropriate.

#### *Private metadata*

A private metadata file is essential for providing Pathogenwatch and VibReport with GPS coordinates for each of the isolate sampling locations, and precise sampling dates for each isolate. These are essential for VibReport sample timelines and mapping functions. Detailed instructions on how to create and upload a private metadata file to your analysis collection are available in the VibReport User Handbook (Text S2). In short, a CSV file containing the following column headers is required for upload to VibReport along with your analysis output files:

- name
- day (optional)
- month (optional)
- year OR date
- latitude

- longitude

The ‘name’ column is used to match rows to genome records. A template private_metadata.csv file is available in the GitHub repository [https://github.com/sanger-pathogens/VibReport/blob/main/docs/private_metadata.csv]. In all cases, it is strongly recommended that a user includes both day and month data as this allows for more accurate temporal tracking of isolates in the reports. More information is available in the VibReport User Manual (Text S2), including next steps once a private metadata file is ready for upload.

##### *Navigating VibReport*

Within the VibReport interface, there are four tabs. In the first tab, ‘Upload & Preview Files’, a user can drag-and-drop their input files into the app. Previews of the uploaded files are also available in this view. In the second tab, titled ‘Select Report Type’, the user selects one of four report types (Table 1). For Level 3 and Executive Summary reports, a user can include custom text to describe an outbreak, provide additional context for the report reader, or add their own interpretations and conclusions. In the third tab, titled ‘Generate Report’, a title and date of analysis can be added prior to report generation. A user can click ‘Generate Report’ when satisfied with their selections. Once ‘Generate Report’ has been clicked, the rendering process then runs in the background. Upon completion, a user is presented with a green box stating ‘PDF/HTML Report Generated Successfully!’. Finally, users can download their report to their machine. The fourth tab is the ‘User Handbook’ (Text S2). It represents the most up-to-date version of the User Handbook in HTML format, with an option to download the PDF version also.

##### *VibReport code conditional arguments*

The dynamic rendering of sentences in Level 2, Level 3, and Executive Summary reports operates at multiple levels. At its simplest level, count-based summaries are presented for different predictions – such as predicted sequence types, serogroup predictions, and predicted plasmid types – and these are assembled into formatted sentences that correctly handle singular and plural forms, with appropriate verb conjugation (e.g. “one isolate *is*” vs. “three isolates *are*”), and Oxford comma placement when listing three or more items. The helper functions `pluralise_isolate()` and `verb_is_are()` support grammatical accuracy.

At a more complex level, multi-layered conditional blocks evaluate combinations of data features to generate interpretive text. For example, when summarising genetic diversity, VibReport calculates the median and interquartile range (IQR) for the pairwise SNP distance matrix, classifies diversity into one of five ordinal categories (very low = median ≤ 2 SNPs; low = median 3-5 SNPs; moderate = median 6-20 SNPs; high = median 21-50 SNPs; very high = median > 50 SNPs), counts the number of identical (0 SNPs) and closely related (≤ 5 SNPs) isolate pairs, computes the proportion of all pairwise comparisons that fall within this range, and then selects from a set of pre-defined natural language descriptors (e.g. “most isolates being very closely genetically related” if ≥ 80% of pairs are ≤ 5 SNPs apart, vs. “minimal close genetic relationships detected” if < 10%). These are combined to construct a single sentence that conveys both the statistical summary and biological interpretations. It is important to emphasise that Generative AI is not utilised by VibReport when constructing reports, and that sentences are generated solely based off interactions between input data combinations matching pre-defined descriptors.

Similar logic extends to the GTFCC public health assessment and quality control sections, where conditional blocks determine which notification text is displayed based on combinations of data quality scores, PopPUNK lineage assignments, and *ctxAB* completeness. When data are absent or insufficient (e.g. if the SNP matrix is missing) VibReport presents “fallback” statements (e.g. “SNP distance data not available”) instead of returning errors or blank sections in the report. This ensures that reports are as complete as possible, given the available data, and that when data are absent, this is communicated clearly to the reader.

##### *Quality control and detection of pandemic-causing* V. cholerae *isolates*

VibReport employs a framework [Outlined in Figure 5 in main text] involving two phases of data quality assessment to evaluate data reliability prior to evaluating whether each genome meets the GTFCC definition for cholera in Phase 3.

###### **Phase 1 – Per-isolate quality filtering:**

In Phase 1, every isolate in the submitted dataset is individually evaluated against four assembly quality metrics – $N_{50}$ (a measure of assembly contiguity), number of contigs, genome length, and GC content – using guideline thresholds specific to *V. cholerae* and aligning with thresholds used by Pathogenwatch [72]. For each of the four metrics, an isolate is categorised into one of three tiers – optimal, acceptable, or suboptimal. The ranges for these tiers are as follows:

- For $N_{50}$, values ≥ 250,000 bp are classified as optimal, values ≥ 150,000 bp but < 250,000 bp as acceptable, and values < 150,000 bp as suboptimal.
- For the number of contigs, values ≤ 700 are optimal, values > 700 but ≤ 800 are acceptable, and values > 800 are suboptimal.
- For genome length, values between 3,300,000 and 5,300,000 bp are optimal, values between 3,100,000 and 3,300,000 bp or between 5,300,000 and 5,500,000 bp are acceptable, and values outside the 3,100,000-5,500,000 bp range are suboptimal.
- For GC content, values between 41.3% and 48.6% are optimal, values between 40% and 41.3% or between 48.6% and 50% are acceptable, and values outside the 40-50% range are suboptimal.

Any isolate with three or more suboptimal metrics is excluded from both dataset quality score calculation and the subsequent GTFCC definition evaluation. Excluded isolates are listed in Level 2 and Level 3 reports with a recommendation that these be analysed further. Such isolates remain included in some dataset-wide descriptive analyses – including AMR profiling, virulence characterisation, lineage assignment, plasmid detection, and overall genetic diversity – to maintain analytical transparency; they are only removed from the GTFCC public health assessment. In the Level 1 report, the complete assembly statistics table is presented, with each of the four core metrics individually colour-coded (green for optimal, yellow for acceptable, red for suboptimal). In the Level 2 report, isolates not meeting quality standards are enumerated with the specific metrics in which they are suboptimal (e.g. “Samples Not Meeting Quality Standards: 5 of 32 samples (15.6%) do not meet quality standards”); warning boxes identify which isolates fail, and which metrics are affected. In the Level 3 report, these isolates are listed in the ‘Data Quality Assessment’ section within the supplementary information. Users are encouraged to cross-reference isolates excluded due to quality concerns with any isolates assigned to uncertain PopPUNK clusters (e.g. merged or ‘novel’ clusters), as quality issues may contribute to atypical cluster assignments [1].

#### Phase 2A – Dataset-level quality score calculation:

Isolates with fewer than three suboptimal metrics pass Phase 1 quality assessment, and proceed to Phase 2A. Here, isolates are evaluated collectively to produce an overall data quality score on a 0-3 scale. For each isolate that passes, each of the four metrics evaluated in Phase 1 are categorised into one of three tiers – optimal, acceptable, or suboptimal – according to the defined metric-specific thresholds. Each tier carries a numerical weight: optimal = 1.0, acceptable = 0.5, and suboptimal = 0.0. A metric-specific score is then calculated as the weighted average across all quality-passing isolates. The following is an example formula for GC content:

```
gc_score <- (good_gc * 1.0 + acceptable_gc * 0.5 +
poor_gc * 0.0) / total_samples_assessed
```

where good_gc represents the total number of quality-passing isolates that have an ‘optimal’ GC value, acceptable_gc representing the total number of quality-passing isolates that have an ‘acceptable’ GC value, poor_gc representing the total number of quality-passing isolates that have a ‘suboptimal’ GC value, and finally total_samples_assessed being the total number of quality-passing isolates evaluated for that metric. For genome length specifically, if the column is absent from the input data or contains no valid values, a default score of 0.5 is assigned to ensure all assemblies are considered in the analysis. The mean of the four resulting metric-specific scores (each ranging from 0.0 to 1.0) is then calculated and scaled to a 0-3 range by multiplying the mean by 3 using the following formula:

```
assembly_quality_score <- round((n50_score +
contigs_score + length_score + gc_score) / 4 * 3, 2)
```

The final score is interpreted as follows: a score ≥ 2.0 indicates that data quality thresholds have been met; a score ≥ 1.5 but < 2.0 indicates that data quality thresholds have been met but genomic findings should be interpreted with caution; and a score < 1.5 indicates that data quality thresholds have not been met and genomic findings may be unreliable. Importantly, the 1.5 threshold also determines if the GTFCC-based public health assessment analysis can be performed: if the overall quality score falls below 1.5, this evaluation is not performed and results are reported as ‘inconclusive due to data quality concerns’.

**Phase 2B – GTFCC definition evaluation – tiered lineage assessment:**

For datasets achieving a quality score of ≥ 1.5, isolates meeting quality thresholds are evaluated against the Global Task Force on Cholera Control (GTFCC) definition for epidemic cholera in the context of the Cholera-Free Status Framework [2]. This definition requires that an isolate belongs to the 7PET pandemic lineage and possesses complete cholera toxin genes (*ctxA* and *ctxB*). Lineage assignment in is determined by PopPUNK clustering, where assignment to cluster VC1 represents a definitive 7PET identification (https://vibriowatch.readthedocs.io/en/latest/mlst.html#what-is-poppunk) [72]. However, in rare cases PopPUNK may produce merged PopPUNK clusters (e.g. 1_823_923, where the clustering algorithm detects multiple genomic signatures within a single isolate). These merged clusters are designed in PopPUNK to detect possible cases of a chimera between two different lineages (e.g. due to horizontal gene transfer or recombination). Novel cluster assignments (e.g. cluster 1870 is currently the ‘novel’ PopPUNK cluster for *V. cholerae*) can also be produced by PopPUNK in some cases. To address these potential cluster assignments, VibReport employs a tiered lineage classification system, as part of Phase 2B, in which each isolate is categorised as follows:

1) **Definitive:** Isolates assigned to PopPUNK cluster VC1 without any concatenation/merge. These represent unambiguous 7PET lineage assignments. Supporting evidence is not required.
2) **Probable:** Isolates assigned to merged PopPUNK clusters containing “1” (e.g. 1_823_923, indicating that cluster 1 is the primary cluster but additional clusters have been detected) or to novel PopPUNK clusters, where supporting evidence still points to 7PET. Supporting evidence is assessed across three markers: (i) predicted O1 or O139 serogroup, (ii) assignment to a 7PET-associated sequence type (ST69 or ST515), and (iii) complete cholera toxin genes (*ctxA* and *ctxB* present). For merged clusters, the requirement is a confidence category of ‘Moderate’ or higher (score $\geq$ 40), which a complete *ctxAB* profile alone is sufficient to achieve. For novel clusters, all three supporting markers must be present, which yields a score of 80 (‘Very High’).
3) **Possible:** Isolates with merged PopPUNK cluster assignments containing “1” that fall below the ‘Moderate’ confidence threshold (i.e. ‘Low’ or ‘Very Low’) owing to absent or insufficient supporting evidence; or novel PopPUNK clusters carrying exactly two of the three supporting markers. These represent borderline cases where 7PET lineage is plausible but uncertain.
4) **Non-7PET:** Isolates assigned to a cluster with no connection to PopPUNK cluster 1, novel clusters carrying one or fewer supporting markers, and isolates with no cluster assignment.

The confidence system is the mechanism by which VibReport decides, for each isolate, how confident it can be that the isolate belongs to the 7PET pandemic lineage. Each isolate receives a confidence score computed from: the PopPUNK cluster type – the base score given to each isolate depending on cluster type (VC1 = +50 points, merged cluster containing “1” = +30 points, novel = +10 points, all others = 0); the presence of supporting markers (complete cholera toxin genes = +25 points, epidemic-associated ST = +15 points, epidemic-associated serogroup = +10 points, each with a 1.5x multiplier for novel clusters); and quality penalties for merged clusters containing “1” (-5 per additional cluster detected, capped at -15) and for novel clusters (penalty scaled by strength of supporting 7PET evidence: -5 for strong, -15 for moderate, -25 for weak). The ‘Base’ score is the foundational score on which the rest of the calculation is built – a ‘clean’ PopPUNK cluster 1 assignment is already halfway to the maximum of 100 points (50 pts). An evidence multiplier of 1.5 is applied to novel clusters (e.g. 1870) because when PopPUNK assignment is less informative, the supporting evidence matters proportionally more. For all other cluster types, the multiplier remains at 1.0. The resulting score is mapped to a confidence category (Very High ($\geq 80$), High ($\geq 60$), Moderate ($\geq 40$), Low ($\geq 20$), or Very Low ($< 20$)) and is then bounded to the range 0-100 for reporting, so that an isolate whose penalties drive the score negative is categorised ‘Very Low’ but reported as 0.

Lineage tier and toxin status are determined independently: the tiers above are lineage categories, assigned without reference to the toxin test, which is applied separately in Phase 3 (see below). Geno7PET sublineage assignment, which places an isolate within 7PET rather than deciding membership of it, is likewise computed independently and does not contribute to the confidence score or the lineage tier. This quantitative points system was trialled across all test datasets during development. To enhance understanding of this confidence system,

Table S3 presents scenarios A-U spanning each cluster type and supporting marker combination, giving the resulting scores, confidence categories, lineage tiers, GTFCC determinations, and report categories for each.

**Phase 3 – GTFCC inclusion criteria:**

The inclusion of an isolate in the total number of isolates reported as meeting the GTFCC definition for cholera requires both 7PET lineage assignment and the presence of complete cholera toxin genes (*ctxA* and *ctxB*). This is the point at which the lineage tier assigned in Phase 2B is combined with the toxin result. As mentioned previously, only isolates meeting the established quality thresholds (< 3 suboptimal assembly quality metrics) are considered, and all totals are reported against that denominator. The inclusion rules implemented in Phase 3 are as follows:

- ‘Definitive’ isolates (PopPUNK cluster VC1) are included, provided they carry complete *ctxAB*.
- ‘Probable’ isolates are included, provided they carry complete *ctxAB*. These comprise (i) merged PopPUNK clusters containing “1” at ‘Moderate’ or higher confidence, and (ii) novel PopPUNK clusters carrying all three supporting markers.
- ‘Possible’ isolates are always excluded, irrespective of their *ctxAB* status. This applies to merged clusters containing “1” that fall below ‘Moderate’ confidence, and to novel clusters carrying only two of the three supporting markers.
- Any isolate with incomplete *ctxAB* genes – or no *ctxAB* genes at all – is excluded regardless of its lineage tier, including definitive VC1 isolates.

Exhaustively, therefore, three combinations are counted: a VC1 isolate with *ctxAB*; a merged-with-1 isolate with *ctxAB*; and a novel-cluster isolate carrying *ctxAB*, an ST69/ST515 sequence type and an O1/O139 serogroup together. Isolates falling outside the count are not treated as negatives. Each is assigned to exactly one of three further categories:

- **Potential isolates of concern:** Isolates that are one criterion short of the definition, in either of two opposite ways: (i) 7PET lineage evidence with an incomplete toxin profile, or (ii) complete *ctxAB* and a 7PET-associated sequence type but an unresolved (novel) cluster assignment, such that the lineage half of the definition is unconfirmed rather than absent. It is critical that isolates in this group be investigated further – given that they belong to the 7PET lineage they still represent high-risk isolates, and the detection of complete *ctxAB* genes may have been disrupted for various reasons (e.g. low sequencing quality). VibReport therefore reports the toxin profiles as they are found, per gene (‘Present’, ‘Incomplete’ or ‘Not found’), rather than collapsing it to a count. Once a user externally verifies the presence of *ctxA* and *ctxB* in one of these cases, they can edit their Virulence.csv file such that it states ‘Present’ for *ctxA* and *ctxB* rather than ‘Incomplete’.
- **Isolates of interest:** Toxigenic isolates predicted to be serogroup O1 or O139 that are confidently outside 7PET (a non-VC1 cluster; a merged cluster composed entirely of non-1 clusters; or a novel cluster carrying no 7PET-associated sequence type). These fall outside the GTFCC definition on lineage alone, but toxigenic non-7PET O1/O139 isolates are capable of causing sporadic cases and localised outbreaks [3–6].
- **Isolates with no epidemic or pandemic potential:** The remainder. Where any of these carry complete *ctxAB* without further evidence of the 7PET lineage, that is stated explicitly in the report rather than absorbed into the total.

Excluded ‘possible’ isolates are distributed across the first two of these categories rather than forming a category of their own: a merged-with-1 isolate without complete *ctxAB* is a potential isolate of concern, as is a novel-cluster isolate with *ctxAB* and a 7PET-associated sequence type, while a novel-cluster isolate with *ctxAB* and an epidemic serogroup but no such sequence type is an isolate of interest. Together with the isolates meeting the definition, these categories account for every isolate meeting quality thresholds. The complete scenario-by-scenario mapping, from cluster assignment through to reported category, is given in Table S3.

**Public health concern notification:**

The public health concern notification appears at the top of the Level 3 and Executive Summary reports only, and is generated from the Phase 2B and Phase 3 outcome. The category present in the dataset with the highest public health priority determines the notification’s heading and colour, in the order: isolates meeting the GTFCC definition (red), potential isolates of concern (orange), isolates of interest (yellow), and isolates with no epidemic/pandemic potential (green).

Where at least one isolate meeting quality thresholds meets the GTFCC definition, the notification is headed “ISOLATE(S) OF PUBLIC HEALTH CONCERN” and reads: “Isolates of concern detected – [n] of [m] isolates meeting quality thresholds ([x]%) meet the GTFCC definition for cholera”. Where no isolate meets the definition but other categories are present, the leading notification is headed by the highest of those instead – “POTENTIAL ISOLATES OF CONCERN – FURTHER INVESTIGATION NEEDED” or “ISOLATES OF

INTEREST”. Where nothing at all is flagged, the notification is headed with “NO ISOLATES OF PUBLIC HEALTH CONCERN” and reads: “No isolates of epidemic/pandemic potential detected – [m] isolates meeting quality thresholds do not meet the GTFCC definition for cholera”, or similar.

The two reports differ in how the remaining categories are presented. The Level 3 report displays up to four banners in the priority order above, one for each category that’s present, so that every isolate meeting quality thresholds is visibly accounted for. The Executive Summary, constrained to a single page, carries a single banner headed by the highest-priority category, with the remaining categories summarised on a single “Also detected” line beneath it.

Two conditions prevent the assessment from running at all. If the dataset quality score falls below 1.5 (calculated on isolates meeting quality thresholds only), the notification reads “ASSESSMENT INCONCLUSIVE – DATA QUALITY CONCERNS – Results inconclusive due to data quality concerns (score: [s]/3.0, threshold $\geq$ 1.5)”. If no assembly statistics file was supplied, genome quality cannot be assessed and the notification reads “ASSESSMENT NOT PERFORMED – GENOME ASSEMBLY STATISTICS NOT SUPPLIED”, stating explicitly that no conclusion about the GTFCC status of the isolates should be drawn from the report. Where the assessment does run but individual isolates were removed by quality filtering, the notification additionally states: “Results inconclusive for [k] isolates due to data quality concerns”.

**7PET lineage SNP distance check:**

As an additional quality control measure, VibReport performs a SNP distance check for isolates predicted to belong to the 7PET lineage. The 7PET lineage is known to be highly clonal, with isolates from the same outbreak typically being identical or else differing by few SNPs [7,8]. To establish an appropriate threshold for flagging potentially erroneous SNP distances, a collection of 1,935 7PET genomes (PopPUNK cluster 1), including the *V. cholerae* reference genome N16961, was compiled in Pathogenwatch [72]. These isolates spanned a date range from approximately 2009 to 2023. The pairwise SNP difference matrix for this collection was analysed, yielding a 95th percentile value of 104 SNPs (see File S6 for complete analysis). This value was adopted as the threshold including and above which pairwise distances between 7PET isolates may indicate potential sequencing errors rather than true genetic divergence. This issue is particularly relevant for assemblies generated from older sequencing chemistries (e.g. R9.4.1 flow cell chemistry), which can produce genomes with excellent traditional assembly metrics (high $N_{50}$, low contig count, appropriate genome length and GC content) whilst harbouring higher per-base error rates than other technologies or newer sequencing chemistries [9–11].

VibReport implements this check by identifying all isolates in the users ‘analysis isolates’ dataset that are predicted to be 7PET (PopPUNK cluster VC1, or merged clusters beginning with “1_” only), generating a dedicated pairwise SNP distance matrix for these isolates, and flagging any pairwise distances ≥ 104 SNPs. In the Level 1 and Level 2 reports, this check is implemented in the ‘Contextual Phylogenetic Tree - Closest Relatives’ section, where the 7PET SNP distance matrix is displayed in full (Level 1 report) or as a collapsible table (Level 2 report), with values ≥ 104 highlighted in red. Users should note that the 7PET SNP distance matrix is generated from their group of ‘analysis isolates’ only, and does not include the ‘closest relatives’ which are represented by the contextual collection. In the Level 3 and Executive Summary reports, this check is reported in sentence format. If elevated SNP distances are detected, a warning is displayed recommending that the assembly quality for affected isolates be reviewed, and that users should consider validating findings through independent methods or workflows before drawing conclusions about genetic relationships. If all 7PET pairwise distances are < 104, a confirmation message is displayed indicating that SNP distances are within the expected range for this lineage. This check does not prevent the public health concern notification, but instead provides an additional layer of information for users to consider when interpreting genomic results.

##### *AMR classifications*

Every isolate in a dataset receives a Frontline AMR Score: an objective 0-3 value describing predicted resistance to the three frontline antibiotics used in cholera treatment – doxycycline, azithromycin and ciprofloxacin [12]. It is calculated from Pathogenwatch phenotypic predictions in the uploaded Antibiotics.csv file: each antibiotic contributes 1 point for full predicted resistance (‘Resistant’), 0.5 for predicted partial resistance (‘Intermediate’) and 0 for otherwise (‘Not found’), giving seven possible values in steps of 0.5. Isolates with no predicted AMR phenotype data receive no score, reported distinctly from a score of 0. The score is objective and is purely descriptive based on predicted resistance to the three frontline antibiotics: isolates are not placed into named tiers, because a phenotype prediction does not support that clinical judgement. It is a framework used internally by VibReport and is not a recognised method of AMR stratification endorsed by the WHO or the GTFCC, so users are advised to cross-check isolate AMR profiles against other commonly-used stratification systems. As VibReport is a genomic report card, the score is always derived from phenotypic predictions. Laboratory-observed resistance data does not contribute to it, even where supplied in the private metadata file. Laboratory phenotypic data is used exclusively by the concordance check described below, and all AMR displays in each report are labelled as being derived from phenotypic predictions based on genotype.

The choice of these three antibiotics aligns with recommendations from the WHO and GTFCC for cholera case management and antimicrobial surveillance. In their 2022 Interim Technical Note titled ‘Use of antibiotics for the treatment and control of cholera’ [12], the GTFCC states that

> “given that all antibiotics used against cholera have had documented resistance, the choice of empiric antibiotic should be guided by sensitivity to the local *V. cholerae* strain. When documented to be susceptible, doxycycline is the first choice of treatment for all patients: adults, including pregnant women, and children. Ciprofloxacin or azithromycin can be used as alternatives in situations where there is doxycycline resistance. Erythromycin and tetracycline are less preferred options”.

Pathogenwatch can predict that an isolate displays ‘INTERMEDIATE’ resistance, meaning that some, but not all, of the genetic components of an antimicrobial resistance mechanism are detected. Such isolates may exhibit reduced antibiotic susceptibility without being completely resistant, which is why an intermediate call carries half the weight of a full one rather than being discarded or treated as equivalent. The phenotypic expression of antimicrobial resistance, in any case, should be measured in the laboratory to determine the full extent of the resistance displayed [13].

Several score values are ambiguous in isolation (e.g. a score of 2 can arise from full resistance to two of the three antibiotics, or from full resistance to one plus partial resistance to the other two) so each isolate also carries a label naming the call for each antibiotic, for example “Frontline AMR Score: 2.5/3 (predicted resistance per antibiotic – Doxycycline: full, Azithromycin: full, Ciprofloxacin: partial)”, which the reports quote wherever an individual isolate is described. The score is visualised on a continuous colour scale spanning the full 0-3 range so that adjacent half-point scores remain distinguishable. It colours the isolate markers on the ‘Geographic Distribution & Genetic Relatedness’ maps in the Level 1 and Level 2 reports, the points on the Level 1 isolate collection timeline, and the per-location pie charts on the Level 3 geographic distribution map. Grey is used for isolates with no AMR genotype data, so that missing data never reads as a confirmed absence of resistance.

**Phenotype-genotype concordance:**

With the understanding that experimental error can arise when carrying out antibiotic susceptibility testing (AST) in the laboratory, VibReport provides a concordance check comparing users laboratory AST phenotypic results against Pathogenwatch phenotypic predictions. Users may supply a column titled ‘AMR PHENOTYPE’ in the private metadata file recording, from laboratory minimum inhibitory concentration (MIC) results or other experimental assays, which antimicrobials each isolate was observed to be resistant to, and an additional optional column titled ‘AMR PHENOTYPE TESTED’ recording which antimicrobials were tested (see Text S2 for further instructions). The check appears as a per-isolate, per-antibiotic table in the Level 1 report and in narrative form in the Level 2 report. Unlike the Frontline AMR Score, this check is not restricted to just the frontline three: every antimicrobial for which both a phenotype call and a prediction exist is evaluated. Each pair is assigned one of eight categories – Concordant R, Concordant S, Concordant (R/I),

Phenotype-only R, Genotype-only R, Possible discordance (S/I), Untested, and Not in genotype panel – of which only the first 6 are scored; untested pairs and antimicrobials against which resistance is not predicted are reported separately rather than counted as agreement or disagreement.

The ‘AMR PHENOTYPE TESTED’ column matters because a susceptible call can only be made about an antimicrobial that was actually tested. Where it is populated, the tested panel is taken directly from it. Where an isolates cell is empty, no susceptibility is assumed: if that isolates phenotype field names resistant agents its panel is taken to be just those agents, and if it names none the isolate is reported as untested throughout rather than as susceptible. Where the column is absent altogether, the frontline panel (DOX, AZM, CIP) is assumed to have been tested and the reports disclose how many of the evaluated pairs rest on that assumption rather than on a laboratory result.

##### *Executive Summary reports*

The Executive Summary report is the most condensed of the four report types (Figure 1(b.4)), designed for senior decision-makers who need an immediate, unambiguous answer as to whether the genomic data indicate epidemic cholera. It is produced as a single-page A4 PDF through LaTeX typesetting and structured as a bullet-pointed briefing document, modelled in part on the format used by COG-UK for COVID-19 advisory reports presented to the SAGE during the pandemic [14]. The design philosophy for the Executive Summary report is that a senior official should be able to read the entire document in under two minutes and understand the public health significance of the genomic findings, without requiring any background in genomics or microbiology.

The header displays the report title, the organisation, and country entered by the user, the report date, the isolate collection period, and the name of the individual or team who carried out the analysis. A user-supplied header image (e.g. a ministerial or institutional logo) can be rendered in the top-right corner. Immediately below it, the *In Silico* Public Health Assessment notification is rendered as a single coloured box (LaTeX tcolorbox), headed and coloured by the highest-priority isolate category the dataset contains, with any remaining categories condensed onto a single ‘Also detected’ line (see above).

The body of the report consists of a series of dynamically generated bullet points – typically five to eight depending on the dataset and user configuration:

1) **Genomic epidemiology context (optional, toggled in-app):** One sentence on the value of genomic epidemiology for cholera surveillance.
2) **What was analysed, and where:** The number of *V. cholerae* isolates submitted, the number of distinct sampling locations, the countries of isolation, and the collection date range. Countries are detected by intersecting GPS coordinates with Natural Earth country polygons, with a ~10 km buffer re-test for near-shore coordinates, and falling back to the metadata isolation field where coordinates are absent.
3) **Data quality assessment:** The overall quality score and the number of isolates it rests on; where isolates were excluded by Phase 1 filtering ($\geq 3$ suboptimal metrics), the number excluded and the number remaining.
4) **Sequencing quality concern (conditional):** Shown only where the 7PET SNP distance check detects elevated pairwise distances. This differs from the

Level 3 report, where the same check is reported in the supplementary information regardless of outcome; here it appears only when it represents a potentially actionable concern.

5) **GTFCC definition:** The definition quoted verbatim [2,15], and how many quality-passing isolates meet it. Where isolates fall outside it, their number is given and attributed to the categories summarised in the notification above. The reader is directed to the Level 3 and Level 2 reports for the inclusion and exclusion criteria.

6) **Antimicrobial resistance:** Reported as the Frontline AMR Score and labelled explicitly as predicted (genotypic) only. Where isolates meet the GTFCC definition the analysis is restricted to those isolates, reflecting the report’s focus on epidemic cholera; otherwise it covers all quality-passing isolates and states that it is doing so. Predicted full and partial resistance counts and percentages are given for doxycycline, azithromycin and ciprofloxacin, followed by how many isolates carry predicted resistance to at least one frontline antibiotic, how many to all three, and how many had no predicted AMR data. Detected resistance-transmitting plasmids are appended as a closing sentence.

7) **Genetic relationships:** Overall diversity across all quality-passing isolates (level (very low to very high, from the median pairwise SNP distance), median, and interquartile range) followed by clonality within the highest priority group the dataset contains: the GTFCC-meeting isolates where there are at least two, otherwise the isolates of interest, so that a dataset with no GTFCC isolates still receives a clonality answer. For that group, the report states how many isolates are genetically identical (0 SNPs) to at least one

other, and how many differ by 1-5 SNPs from at least one other without being identical to any. A closing sentence then interprets the diversity level: recent transmission and/or a common source at low diversity; multiple introductions or local evolution at moderate diversity; additionally non-7PET isolates or sequencing artefacts at high diversity. Contextual isolates are excluded from this analysis and users are instead invited to interpret the phylogenies in the Level 1 and Level 2 reports and record their conclusions in the free-text boxes of the Level 3 and Executive Summary reports.

8) **Additional observations (optional):** A free-text field completed by the user in-app, for findings that cannot be derived automatically: closest relatives from the phylogeny, notes on isolates outside the GTFCC definition, or specific public health recommendations. This is omitted if left blank.

To ensure the report remains as close to a single A4 page as possible, VibReport counts the conditional elements that will render – the genomic epidemiology statement, the sequencing quality concern bullet, the extended data quality text, the plasmid sentence, and additional observations exceeding 100 characters – and reduces the bullet-section font size where three or more are present or where the additional observations alone exceed 100 characters. Finally, a footer records that the report was generated using VibReport from Pathogenwatch analyses, and states that VibReport is a research and surveillance tool only, not a diagnostic tool.

##### *Level 3 reports*

Level 3 reports are designed for presentation to senior decision-makers. They are produced as a PDF through LaTeX typesetting, and are split into two sections. Section 1 opens with a ‘public health assessment summary’, followed by ‘key genomic findings’, a free-text ‘background and context’ section, a map on which isolates and their respective locations are presented, auto-generated ‘implications of findings’, and free-text ‘interpretation and conclusions’ (Figure 1(b.3)). Both free-text sections are written by the user; this reflects the fact that only the user knows their audience, and the information that should be included in a report to make it relevant in their context. These sections can also be left blank.

The *In Silico* Public Health Assessment notification occupies its own ‘Public Health Assessment Summary’ section, which precedes the ‘Key Genomic Findings’ section. It comprises up to four banners (one for each isolate category the dataset contains) presented in descending order of public health priority (see above), beneath a scope line stating how many isolates the assessment was carried out on. Approximately ten sentences then follow in the ‘Key Genomic Findings’ section, summarising the genomic analysis carried out on the users’ genomes. These include information about the analysis methodology, isolate locations, overall data quality, isolates not meeting genomic data quality standards, key lineages detected, Geno7PET sublineages where these are reported, key virulence profile, ST and serogroup predictions, (predicted) AMR profile, plasmids detected, and genetic diversity analysis. This section is structured. Firstly, it immediately informs the reader/audience of a key message – whether or not the isolates in the collection are predicted to be epidemic-causing *V. cholerae* as defined by the GTFCC. The reader is then led through a brief synopsis of the analysis methodology and genetic diversity analysis, giving the reader an idea of how similar the isolates are to one another. It should be kept in mind that the analysis presented in this summary is based on all isolates in the collection, including those that may not have met quality thresholds to be assessed against the GTFCC definition for cholera.

After the ‘Key Genomic Findings’ section, a reader encounters a map in the ‘Geographic Distribution’ section. Here, user’s own analysis isolates are represented by pie charts, the size of which is proportional to the number of isolates from a location, and coloured by the Frontline AMR Score of those isolates. The score is shown on a continuous colour scale spanning its full 0-3 range, sampled at each of the seven possible score values, with a grey colour reserved for isolates with no AMR genotype data. The map provides a reader with quick reference to where these isolates were obtained, how they are dispersed, the numbers of isolates within each location, and the predicted frontline resistance of groups of isolates in certain locations. Readers are also encouraged to review the interactive maps and ‘Interactive Sample Timeline’ in the Level 2 or Level 1 reports (see below).

The ‘Implications of Findings’ section concludes Section 1, and expands on earlier notifications which highlighted the presence of isolates in the dataset satisfying the GTFCC criteria for epidemic cholera. Such isolates are deemed to be ‘isolates of public health concern’, and this section outlines the number of isolates meeting this definition, and how they met the criteria. Isolates which may have merged or novel PopPUNK cluster assignments, but have been included by inferring from supporting evidence (ST, serogroup predictions, or *ctxAB* presence/absence), are also discussed. The section then describes the other isolate categories flagged in the assessment summary: potential isolates of concern and isolates of interest. Isolates in the dataset that do not meet the GTFCC definition for cholera are then accounted for as a whole, along with reasoning as to why they do not meet the definition, cross-referencing those already described above rather than restating them. A suggestion that these isolates should be investigated further is provided, and the reader is encouraged to review Level 1 or Level 2 reports for further details. The Frontline AMR Score of isolates meeting the GTFCC criteria is then summarised together with the distribution of scores across those isolates. References to supplementary material, containing complete descriptions of the Frontline AMR Score criteria, are included also. Finally, further information about plasmids detected in the dataset are reported, including the number of isolates predicted to harbour plasmids, as well as the plasmid types detected.

Section 1 concludes with a summary of the genomic relationships observed specifically between the isolates in the collection that meet the GTFCC definition. It states the number of isolates that are genetically identical (0 SNPs) to at least one other isolate in the collection, and the number of isolates which differ by 1-5 SNPs from at least one other isolate in the collection. It classifies genetic diversity based on defined thresholds (very low = median $\leq 2$ SNPs; low = median 3-5 SNPs; moderate = median 6-20 SNPs; high = median 21-50 SNPs; very high = median $> 50$ SNPs) and reports the IQR (25% - 75%) for the SNPs, and the median for the IQR. The reason for calculating the IQR for the SNP differences within the dataset instead of reporting the actual range with maximum/minimum values was to cut out any outliers which may have been sequenced or any (minority) environmental *Vibrio* which may skew the maximum SNP value. Overall, Section 1 should amount to ~three to four sides of A4 paper.

Section 2 contains five subsections of supplementary information text, much of which is automatically generated. It is designed to be a convenient reference for those presenting reports to decision-makers; it describes the key QC aspects of the analysis, as well as the key inclusion/exclusion criteria and cut-offs used for automated decision-making – much of which has already been described in detail.

A ‘Data Quality Assessment’ subsection describes how data quality was evaluated across all the isolates in the collection, and how the data quality score is calculated. It also contains a list of isolates which do not meet acceptable thresholds for data quality metrics, and implements the ‘7PET Lineage SNP Distance Check’. The ‘Frontline AMR Score Criteria’ subsection explains what each of the seven possible scores (0 to 3, in steps of 0.5) represents in terms of predicted full and partial resistance to the three frontline antibiotics, and how many isolates in the dataset hold each score. The ‘Additional Virulence Contributors’ subsection acknowledges the importance of the *ctxAB* cholera toxin genes, and highlights the need to consider other virulence genes, including those encoding the toxin co-regulated pilus (TCP), with the report explaining why these genes are important for genomic surveillance. The ‘*In Silico* Public Health Assessment’ has been explained in earlier sections. Lastly, the report includes a list of references used to provide additional information, and a reminder to refer to the more comprehensive Level 1 and Level 2 reports for further technical details.

Akin to the Executive Summary report, the Level 3 report is intended to alert a user immediately when *V. cholerae* are detected which meet the GTFCC criteria for an epidemic cholera case. The alert is presented on the front page of the report, in a red-framed box (when isolates meeting the definition are present). This should instantly draw the attention of readers and public health decision makers.

##### *Level 2 reports*

This third report is designed for knowledge users such as heads of laboratories – familiar with all aspects of the work that their teams are performing, but not necessarily needing to see all the granular detail from each analysis. VibReport produces a HTML-style report which combines the granularity and interactivity of the Level 1 report with condensing information in a manner akin to the Level 3 report, presenting data and analyses in dropdown tables which can be expanded as desired, while also rendering key visualisations and highlighting the necessary information for decision-making (Figure 1(b.2)).The Level 2 report contains six main numbered sections: ‘Executive Summary’, ‘Summary of Key Genomic Findings’, ‘Isolate Metadata’, ‘Detailed Results’, ‘Assessment of Genomic Data based on GTFCC Guidance’, and ‘Appendix’.

The ‘Executive Summary’ section summarises the report contents, the number of isolates, unique locations and date range covered, the goal of the report, its intended audience, and the tools and databases used for analysis. The ‘Summary of Key Genomic Findings’ summarises the lineages detected (notifying immediately if 7PET is detected, and separating clean PopPUNK assignments from merged/novel ones), the Geno7PET sublineages assigned within 7PET, predicted serogroups (highlighting O1/O139), sequence types (highlighting ST69 and ST515), key virulence factors, predicted resistance to the WHO/GTFCC frontline antibiotics, predicted plasmids, and genetic diversity across the dataset. It closes with a collapsible ‘Genomic Summary Table’ integrating metadata, typing, AMR, virulence and assembly statistics for every isolate, downloadable from the report as CSV or Excel for merging with epidemiological data. The ‘Isolate Metadata’ section then provides the users own metadata for all isolates as a collapsible table.

The ‘Detailed Results’ section includes a ‘Data Quality Summary’, containing four histograms describing key assembly quality metrics ($N_{50}$ contiguity, number of contigs, genome length, and GC content). Isolates falling within the ‘optimal’ ranges defined for *V. cholerae* are shown in green, ‘Acceptable’ in yellow, and those outside both ranges in red, providing an at-a-glance snapshot of dataset quality. The ‘Assembly Quality Summary’ beneath reports the number and proportion of isolates in each bin for each metric. Isolates suboptimal for three or more metrics are reported under ‘Isolates Not Meeting Quality Standards’, with a list of ‘Isolates Requiring Quality Review’ and suggested courses of action; where none fail, this is also stated explicitly. A closing note warns that assembly metrics do not detect the systematic sequencing errors that can potentially generate spurious SNPs and directs readers to interpret them alongside the tree and 7PET SNP check..

The ‘Isolate Characterisation’ subsection reports the STs and predicted serogroups across the dataset, the plasmid sequences detected by PlasmidFinder, and the number of isolates in PopPUNK cluster 1. It also identifies isolates which may be 7PET despite merged/novel cluster assignments, assigning each a definitive, probable, possible or non-7PET status, enabling a user to identify isolates for which analysis might be hampered by poorer-quality assemblies but which may still be 7PET. Geno7PET sublineages are then reported alongside collapsible reference tables for PopPUNK clusters and Geno7PET classes. The full typing table then closes the subsection.

The ‘Virulence & Antimicrobial Resistance (AMR) Overview’ subsection presents a ‘Virulence Profile’ heatmap which displays red tiles where a gene or gene cluster (x-axis) is present in a genome (y-axis), yellow tiles for partial presence, and grey/white tiles for not found. The heatmap is interactive and users can zoom in/out which can be particularly useful for datasets greater than ~50 genomes. A ‘Predicted Antimicrobial Resistance Profile’ heatmap of the same form follows, listing the GTFCC/WHO frontline antibiotics first. A text-based summary of how many isolates are predicted resistant to each antibiotic sits above each heatmap, with collapsible tabular versions below. AMR displays are based on phenotypic predictions, as previously mentioned: laboratory-derived AST phenotypes supplied in the private metadata do not override the prediction, but are compared against it in a closing concordance statement giving the percentage agreement and the number of discordant pairs, which are itemised in the Level 1 report.

The fourth subsection, ‘Contextual Phylogenetic Tree – Closest Relatives’, displays the Newick tree and associated metadata from the contextual collection (Text S2 describes how the contextual collection is made). VibReport first reports any of the users isolates absent from the tree, with their source, location and PopPUNK cluster, noting that they remain in every other analysis; where none were trimmed, this is confirmed. The midpoint-rooted neighbour-joining tree is visualised interactively, with analysis isolates as yellow tips and contextual isolates as blue. Hovering over a tip gives more information about that isolate, including its PopPUNK lineage and Geno7PET sublineage; the tree can be zoomed for larger datasets (greater than ~250 isolates). Branches are coloured by isolate location, a colour block indicates year of collection/isolation, and a SNP-distance scale bar is included. Users are encouraged to remove non-7PET and environmental isolates when creating their contextual collection (Text S2), as their diversity may obscure relationships between clinical 7PET isolates and can potentially limit the understanding of transmission dynamics; a carefully constructed tree can support the pinpointing of outbreak sources and help to distinguish local persistence of epidemic *V. cholerae* from new importations. VibReport then implements its 7PET SNP distances check, restricting the matrix to isolates in PopPUNK cluster 1 or a merged cluster beginning 1_ and flagging any pairwise distance ≥ 104 with a recommendation to review assembly quality before drawing conclusions about transmission; users are also informed when all distances fall within the expected range. The SNP distance matrices and contextual tree metadata are available in the report.

The final subsection, ‘Geographic Distribution & Genetic Relatedness’, includes an interactive map on which each point represents a genome, coloured by its Frontline AMR Score (see above). Pairwise genetic relatedness is overlaid as dashed lines connecting isolates ≤ 20 SNPs apart, hidden by default and toggled from the layer control. Line colour reflects similarity (darker for closer relationships (black = 0 SNPs), lighter for more distant) and a slider filters links by SNP distance (default 20). Users can click datapoints and links to learn more about isolates and their relatedness; hovering over an isolate highlights every isolate it links to at the current threshold, and isolates sharing coordinates are jittered so overlapping points remain separable. Guidance on interpreting SNP distances in 7PET *V. cholerae*, the full criteria behind the Frontline AMR Score, and a per-isolate table giving predicted resistance to each of the three antibiotics alongside the resulting score, sit below the map.

The fifth section, ‘Assessment of Genomic Data based on GTFCC Guidance’, is dynamically rendered and roots genomic results in the GTFCC definition, stating which isolates meet it and why. Firstly it walks the user through their own dataset: how many isolates were submitted, how many were excluded for poor assembly quality, and how many proceeded to lineage assessment. Isolates that do not meet the definition are listed and justified in three groups: ‘Potential Isolates of Concern’, ‘Isolates of Interest’, and isolates with no epidemic or pandemic potential. For the isolates meeting the definition, the report states their Geno7PET sublineages, their resistance to the frontline antibiotics and the resulting distribution of

Frontline AMR Scores, and the number carrying plasmids and the number of distinct plasmid types. While VibReport cannot determine if resistance-conferring genes or SNPs are present on detected plasmids, it reminds the reader that AMR determinants can be located on MGEs. The section concludes with the genomic relationships observed between the isolates, in the same format as the ‘Implications of Findings’ section of the Level 3 report, reporting identical and closely related isolates and utilising IQR ranges rather than maximum/minimum to reduce the risk of misinterpretation due to outliers.

The sixth and final section is the ‘Appendix’. This contains a list of references used to provide background information to analysis and interpretation aides. The analysis platforms used are cited, before concluding with information about how the report was generated using VibReport and a statement that VibReport is a research and surveillance tool only, not a diagnostic tool.

##### *Level 1 reports*

Level 1 reports contain an exhaustive array of bioinformatic analyses and statistics, in an interactive HTML format (Figure 1(b.1)). They cover the same underlying analyses as the Level 2 report but present them as full data tables with more in-depth descriptions of specific analyses which occur within Pathogenwatch to produce the results, rather than as condensed narrative summaries. Most of the core data tables in this report are presented in full rather than as collapsible dropdown tables.

Some sections are unique to the Level 1 report. The first is an interactive isolate collection timeline displaying the temporal distribution of isolates, where each bar represents the number of isolates collected or isolated on a given date, colour-coded by Frontline AMR Score. Interacting with the chart will display relevant dates, the number of isolates collected/isolated on that particular date, and a full breakdown of every score present on that date rather than only the segment under the cursor. The timeline aggregates by day, month or year according to the precision of the dates supplied.

The Level 1 ‘Assembly Statistics’ section is presented differently to the Level 2 report. In-depth descriptions of each statistic are provided. The full table of assembly statistics for all isolates is shown underneath the descriptions, including the four measures contributing to the data quality assessment (see above), which are colour-coded per cell rather than per row (green within the ideal range for *V. cholerae*, yellow borderline, red outside acceptable thresholds) so a user can pinpoint the exact quality weakness of each genome. This portrayal of the key assembly statistics – as well as all of the other assembly statistics such as ‘Core Matches’, ‘% Core Families’, ‘% Non-Core Genome’ and ‘Non-ATCG’ – for all the isolates allows a user to browse through all assembly statistics for their genomes, while being alerted to isolates which may require further attention. The section also recommends confirming completeness and contamination with external tools such as CheckM.

The Level 1 report includes additional tables, such as MLST results, PlasmidFinder results, the AMR phenotype-genotype concordance check, and additional heatmaps. The concordance section reports the proportion of antibiotic-isolate pairs on which the laboratory phenotype and the genomic prediction agree and tabulates the discordant pairs, framing discordance as informative rather than erroneous. The PlasmidFinder table notes that only plasmids are included in the report, and that other mobile genetic elements important to AMR in *V. cholerae*, such as ICE/SXT, must be determined by methods external to Pathogenwatch.

The heatmaps include an interactive score matrix, an AMR-associated mutations heatmap, and an AMR-associated genes heatmap. The latter two appear only where the corresponding files have been uploaded, and the genes heatmap particularly flags known caveats such as the silent *catB9* chloramphenicol acetyltransferase gene. The Score Matrix heatmap visualises the final score matrix that is used to build the neighbour-joining phylogenetic trees within Pathogenwatch. The score is the number of SNP differences normalised by the percentage of the core genome that has been matched. This heatmap can help users identify specific patterns between groups of isolates in their dataset and its rows and columns are hierarchically clustered so that those patterns become apparent.

It is important to highlight the similarities and differences between each report format, which reflect their target audiences. Executive Summary and Level 3 reports are designed to be read by decision-makers, who may not have a scientific background or expertise in genomics. After consultation with experts in the field who have experience presenting genomic data analysis results to senior stakeholders, it was agreed that phylogenetic trees can be misinterpreted by non-experts, and should not be presented in Level 3 and Executive Summary reports; we instead provide alternative information in the form of SNP distances. The Level 2 report is instead designed with laboratory directors in mind – individuals who understand the scientific basis of the analyses presented, but do not need to examine every detail meticulously. Such individuals are likely to understand and interpret phylogenetic trees and heatmaps, and identify patterns associated with pandemic *V. cholerae*. Therefore, we include some technical detail in Level 2 reports, as well as concise text-based summaries similar to those in Level 3 reports. The Level 1 report, by contrast, is written for genomics or microbiology practitioners – those performing the experimental or bioinformatic analyses. Given that audience, it presents all available results without any assessment of the implications of the genomic data, so that a reader can analyse these data in their own manner and come to their own conclusions.

As report types become more concise, the importance of genomic data being reliable for decision-making increases. Therefore, the Level 2, Level 3, and Executive Summary reports place a heavy emphasis on quality control, applying explicit thresholds and excluding potentially unreliable isolates from their assessments. The Level 1 report instead exposes the underlying quality data in full and leaves that judgement to the reader. The details of how VibReport addresses QC are presented above, reflecting its importance to users and their audiences, and particularly for those using Executive Summary and Level 3 reports.

##### *Data Handling and Privacy Verification*

VibReport processes all user-supplied data within the local execution environment and does not transmit genomic data or metadata to external services. We verified this for the Docker deployment by running a complete session (upload of 13 Pathogenwatch analysis output files (Yemen dataset) and generation of all four report types) while recording the container’s filesystem and network activity. All 63 files created during the session, including the uploaded files themselves, the rendered reports and all intermediate artefacts, were confined to a single session-specific subdirectory of the containers temporary directory (R’s `tempdir()`). The only files written outside that directory were font and stylesheet caches and VibReport’s own logo images, none of which contain user data. No host filesystem was mounted into the container (Docker reported an empty `Mounts` array), so uploaded data cannot persist to the host through that route.

A packet capture of all container network traffic recorded connections to only two external destinations: OpenStreetMap tile servers, for the basemap of the Level 3 map, and Plotly’s content delivery network, from which a reduced JavaScript bundle is downloaded to limit the file size of the HTML reports. Both are downloads of public static assets, neither transmits genomic data or metadata, and both fail gracefully if unavailable. After container removal (`docker stop && docker rm`), the host directory holding the container’s writable layer no longer existed, and a new container started from the same image contained no files in `/tmp`. This analysis confirms that session data is destroyed with the container, as documented in the repository README. The verification script (check_privacy.sh) and all captured evidence are provided in File S8.

**a.**

**Haiti 2022 dataset - Executive Summary report**

ISOLATES OF PUBLIC HEALTH CONCERN

**Isolates of concern detected - 16 of 16 isolates meeting quality thresholds (100.0%) meet the GTFCC definition for cholera.**

**b.**

**China 2005-2014 dataset - Level 3 report**

ISOLATES OF INTEREST

**Isolate of interest detected - 1 of 13 isolates meeting quality thresholds (7.7%) is a toxigenic *V. cholerae* isolate of serogroup O1 that has not been assigned to the 7PET lineage (PopPUNK cluster VC2).**
*It carries both cholera toxin genes but is not assigned to 7PET, so it falls outside the GTFCC definition for cholera and is not expected to cause epidemic cholera. Toxigenic non-7PET O1 isolates can nonetheless cause sporadic cases and localised outbreaks.*

ISOLATES WITH NO EPIDEMIC/PANDEMIC POTENTIAL

**The remaining 12 of 13 isolates meeting quality thresholds (92.3%) show little or no evidence of epidemic or pandemic potential.**

Figure S1: Contrasting Public Health notifications as depicted in Example 1. Details of the distinctions between these notifications are described in the main text.

Table S1: Packages needed for VibReport, using Environment: R v4.6.1, Bioconductor v3.23, CRAN snapshot cloud.r-project.org, base image rocker/geospatial:4.6.1

| Package | Version | Source | Function | Citation |
|---|---|---|---|---|
| shiny | v1.14.0 | CRAN | Web application framework for R | [16] |
| shinydashboard | v0.7.3 | CRAN | Creates dashboards with ‘Shiny’ | [17] |
| ape | v5.8-1 | CRAN | Analyses of phylogenetics and evolution | [18] |
| ggtree | V4.2.0 | Bioconductor | Visualisation of tree and annotation data | [19–22] |
| DT | v0.34.0 | CRAN | Wrapper for the JavaScript library ‘DataTables’ | [23] |
| leaflet | v2.2.3 | CRAN | Creates interactive web maps with the JavaScript ‘Leaflet’ library | [24] |
| dplyr | v1.2.1 | CRAN | Data manipulation | [25] |
| ggplot2 | V4.0.3 | CRAN | Creates data visualisations using Grammar of Graphics | [26] |
| rmarkdown | v2.31 | CRAN | Dynamic documents for R | [27] |
| shinyjs | v2.1.1 | CRAN | Enhances user experience for Shiny apps | [28] |
| knitr | v1.51 | CRAN | Package for dynamic report generation in R | [29] |
| here | v1.0.2 | CRAN | File locator | [30] |
| htmltools | v0.5.9 | CRAN | Set of tools for working with HTML | [31] |
| shinycssloaders | v1.1.0 | CRAN | Adds loading animations to a ‘Shiny’ output while it’s recalculating | [32] |
| shinyWidgets | v0.9.1 | CRAN | Creates custom inputs widgets for Shiny | [33] |
| tinytex | v0.60 | CRAN | Helper functions for compiling LaTeX documents | [34] |
| fresh | v0.2.2 | CRAN | Creates custom ‘Bootstrap’ themes for use in ‘Shiny’ | [35] |
| tidyr | v1.3.2 | CRAN | Tidies messy data | [36] |
| glue | v1.8.1 | CRAN | Interpreted string literals | [37] |
| purrr | v1.2.2 | CRAN | Functional programming toolkit | [38] |

| | | | | |
|---|---|---|---|---|
| heatmaply | v1.6.0 | CRAN | Interactive cluster heatmaps using ‘Plotly’ and ‘ggplot2’ | [39] |
| lubridate | v1.9.5 | CRAN | Date reformatting | [40] |
| readr | v2.2.0 | CRAN | Reads rectangular text data | [41] |
| tidyverse | v2.0.0 | CRAN | R toolkit for data analyses | [42] |
| pheatmap | v1.0.13 | CRAN | Creates heatmaps | [43] |
| plotly | v4.12.1 | CRAN | Creates interactive web graphics using ‘plotly.js’ | [44] |
| janitor | v2.2.1 | CRAN | Toolkit for analysing and tidying messy data | [45] |
| treeio | v1.36.1 | Bioconductor | Toolkit for phylogenetic tree input and output | [46] |
| ggiraph | v0.9.6 | CRAN | Renders ‘ggplot2’ graphics interactive | [47] |
| geosphere | v1.6-8 | CRAN | Spherical trigonometry | [48] |
| RColorBrewer | v1.1-3 | CRAN | ColorBrewer Palettes | [49] |
| ggnewscale | v0.5.2 | CRAN | Multiple fill and colour scales in ‘ggplot2’ | [50] |
| ggtreeExtra | v1.22.1 | Bioconductor | Adds geometric layers onto circular or other layout trees of ‘ggtree’ | [51] |
| tibble | v3.3.0 | CRAN | Creates simple data frames | [52] |
| stringr | v1.6.0 | CRAN | Wrappers for common string operations | [53] |
| ggforce | v0.5.0 | CRAN | Accelerates ‘ggplot2’ | [54] |
| htmlwidgets | v1.6.4 | CRAN | HTML widgets for R | [55] |
| maps | v3.4.3 | CRAN | Draws geographical maps | [56] |
| sf | v1.1-2 | CRAN | Simple features for R – works with spatial vector data | [57] |
| rnaturalearth | v1.2.0 | CRAN | World map data from Natural Earth | [58] |
| rnaturalearthdata | v1.0.0 | CRAN | World vector map data from Natural Earth used in ‘rnaturalearth’ | [59] |
| cowplot | v1.2.0 | CRAN | Streamlined plot theme and plot annotations for ‘ggplot2’ | [60] |
| ggrepel | v0.9.8 | CRAN | Automatically positions non-overlapping text labels with ‘ggplot2’ | [61] |
| scatterpie | v0.2.6 | CRAN | Creates scatter pie plots | [62] |
| ggspatial | v1.1.10 | CRAN | Spatial data framework for ‘ggplot2’ | [63] |
| scales | v1.4.0 | CRAN | Scale functions for visualisation | [64] |

| | | | | |
|---|---|---|---|---|
| gridExtra | v2.3.1 | CRAN | Arranges multiple grid-based plots | [65] |
| jsonlite | v2.0.0 | CRAN | JSON parsing and generation | [66] |
| viridisLite | v0.4.3 | CRAN | Colourblind-friendly colour palettes | [67] |
| data.table | v1.18.4 | CRAN | Fast reading and manipulation of tabular data | [68] |
| gdtools | v0.5.1 | CRAN | Font metrics and font management utilities for R graphics | [69] |
| patchwork | v1.3.2 | CRAN | Combining separate ggplots into the same graphic | [70] |
| prettymapr | V0.2.5 | CRAN | Automates the generation of scale bars and north arrows on R plots | [71] |

Table S2: Pathogenwatch output files required by VibReport;

| File name | Filename pattern | Source | Description |
| --- | --- | --- | --- |
| Private Isolate Metadata | *Please name it:* private_metadata.csv | User-provided (must contain isolate names in *name* column, dates of collection/isolation in *date* or *year* columns, and finally *latitude* and *longitude* columns) | Contains metadata associated with each genome |
| AMR Profile | Antibiotics.csv | Pathogenwatch (analysis collection) | The antibiotics for which resistance phenotypes have been predicted for each genome |
| PlasmidFinder | pathogenwatch-…-plasmidfinder.csv | Pathogenwatch (analysis collection) | PlasmidFinder predicts the presence of plasmids in *V. cholerae* genomes |
| MLST | pathogenwatch-…-mlst.csv | Pathogenwatch (analysis collection) | Multilocus Sequence Typing results for each genome using pubmlst |
| Isolate Typing | Typing.csv | Pathogenwatch (analysis collection) | Lineage assignment (PopPUNK), serogroup prediction, and other genotyping methods carried out on each genome |
| Assembly Stats | Assembly Stats.csv | Pathogenwatch (analysis collection) | Assembly quality statistics calculated for each uploaded genome |
| AMR Variants | AMR Variants.csv | Pathogenwatch (analysis collection) | Presence/absence of AMR-associated |

| | | | |
|---|---|---|---|
| | | | mutations for each genome |
| AMR Genes | Genes.csv | Pathogenwatch (analysis collection) | Presence/absence of AMR-associated genes for each genome |
| Virulence Profile | Virulence.csv | Pathogenwatch (analysis collection) | Identification of virulence markers/gene clusters for each genome, carried out by the Vista virulence tool |
| Score Matrix | score-matrix-….csv | Pathogenwatch (analysis collection) | The final score matrix used to build the neighbour-joining tree in a collection |
| Difference Matrix | difference-matrix-….csv | Pathogenwatch (analysis collection) | Matrix file representing the number of counted SNP differences between each pair of assemblies in the collection |
| Contextual Tree Metadata | Metadata.csv | Pathogenwatch (contextual collection) | Contains metadata for all genomes included in the contextual collection |
| Contextual Tree | Tree.nwk | Pathogenwatch (contextual collection) | A newick formatted file representing the phylogenetic tree for the contextual collection |
