## Supplementary material for "Automated genomic surveillance report cards to enable pathogen control and elimination exemplified by cholera": File S1: CHANGELOG.md

# Changelog

All notable changes to VibReport are documented here. This project follows [Semantic Versioning](https://semver.org/spec/v2.0.0.html) and the format is based on [Keep a Changelog](https://keepachangelog.com/en/1.1.0/).

---

## [Unreleased]

### Added

### Changed

### Deprecated

### Removed

### Fixed

### Security

---

## 2026-12-03

Initial public release.

---
