## Supplementary material for "Automated genomic surveillance report cards to enable pathogen control and elimination exemplified by cholera": File S1: Text_S2_VibReport_User_Handbook.pdf

### VibReport

#### User Handbook

---

*A step-by-step guide to generating automated genomic report cards for* Vibrio cholerae *using VibReport*

---

Prerequisites: Familiarity with Pathogenwatch analysis & basic *V. cholerae* genomics knowledge.

Recommended reading: Tutorial [https://vibriowatch.readthedocs.io/en/latest/] and CholeraBook [https://cholerabook.readthedocs.io/en/latest/].

### Quick Overview

VibReport is an R Shiny application that turns Pathogenwatch analysis output files into actionable genomic report cards for *V. cholerae*. It produces four report types aimed at different audiences, from laboratory scientists through to public health decision-makers.

Examples of minimal private metadata files are shown in Figures 1 & 2.

**Note:** You can download a private_metadata.csv template file from the VibReport GitHub repository with the key columns present [https://github.com/sanger-pathogens/VibReport/tree/main/docs]. You can use this template to populate with metadata for your own isolates.

| | A | B | C | D | E | F |
|---|---|---|---|---|---|---|
| 1 | name | day | month | year | latitude | longitude |
| 2 | ERR11867508 | 16 | 10 | 2022 | 33.83333 | 35.83333 |
| 3 | ERR11867509 | 14 | 10 | 2022 | 33.83333 | 35.83333 |
| 4 | ERR11867510 | 14 | 10 | 2022 | 34.43667 | 35.84972 |
| 5 | ERR11867511 | 14 | 10 | 2022 | 34.54278 | 36.07972 |
| 6 | ERR11867512 | 14 | 10 | 2022 | 34.54278 | 36.07972 |
| 7 | ERR11867513 | 14 | 10 | 2022 | 34.54278 | 36.07972 |
| 8 | ERR11867514 | 18 | 10 | 2022 | 34.54278 | 36.07972 |
| 9 | ERR11867515 | 18 | 10 | 2022 | 34.54278 | 36.07972 |
| 10 | ERR11867516 | 18 | 10 | 2022 | 34.54278 | 36.07972 |

| | A | B | C | D |
|---|---|---|---|---|
| 1 | name | date | latitude | longitude |
| 2 | ERR11867508 | 16th October 2022 | 33.83333 | 35.83333 |
| 3 | ERR11867509 | 14th October 2022 | 33.83333 | 35.83333 |
| 4 | ERR11867510 | 14th October 2022 | 34.43667 | 35.84972 |
| 5 | ERR11867511 | 14th October 2022 | 34.54278 | 36.07972 |
| 6 | ERR11867512 | 14th October 2022 | 34.54278 | 36.07972 |
| 7 | ERR11867513 | 14th October 2022 | 34.54278 | 36.07972 |
| 8 | ERR11867514 | 18th October 2022 | 34.54278 | 36.07972 |
| 9 | ERR11867515 | 18th October 2022 | 34.54278 | 36.07972 |
| 10 | ERR11867516 | 18th October 2022 | 34.54278 | 36.07972 |

*Figures 1 & 2 – Examples of acceptable private metadata CSV layouts*

#### Finding GPS Coordinates (Latitude & Longitude)

If you do not have latitude/longitude for your isolates, you have two options:

- **Online tools:** many free websites let you drop a pin on a map to get coordinates.
- **Geocoder Tool:** available on the Data-Flo platform [https://www.data-flo.io/run/7kyvdz7X5uXeBwxTjjMgjE]. Upload a CSV with ‘name’, ‘date’ or ‘year’, and an ‘isolation’ column (format: ‘City, Country’ e.g. ‘Bahir Dar, Ethiopia’). The tool outputs a new CSV (named ‘private_metadata.csv’) with latitude and longitude columns appended.

**Note:** Data-Flo Account creation is necessary in order for the tool to function. Spelling must be exact.

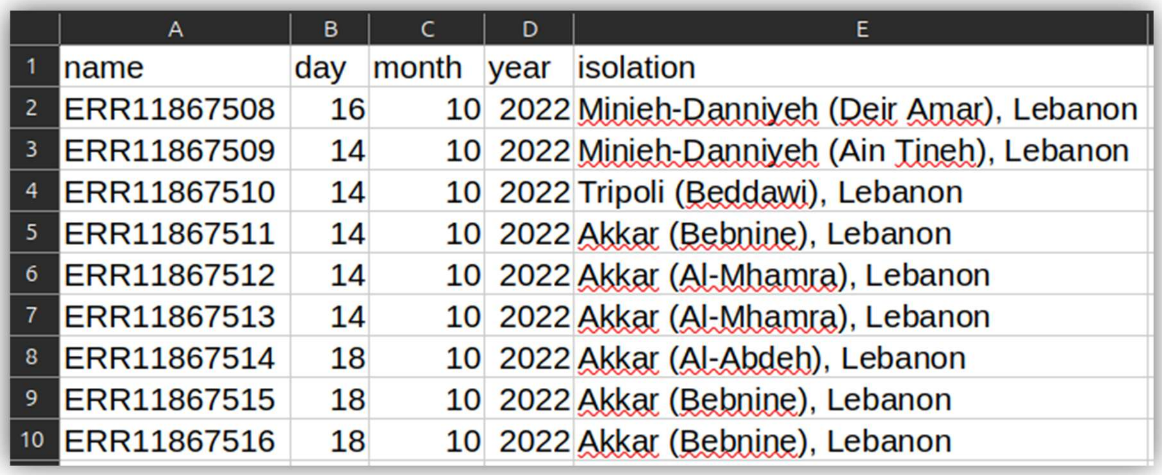

| | A | B | C | D | E |
|---|---|---|---|---|---|
| 1 | name | day | month | year | isolation |
| 2 | ERR11867508 | 16 | 10 | 2022 | Minieh-Danniyeh (Deir Amar), Lebanon |
| 3 | ERR11867509 | 14 | 10 | 2022 | Minieh-Danniyeh (Ain Tineh), Lebanon |
| 4 | ERR11867510 | 14 | 10 | 2022 | Tripoli (Beddawi), Lebanon |
| 5 | ERR11867511 | 14 | 10 | 2022 | Akkar (Bebnine), Lebanon |
| 6 | ERR11867512 | 14 | 10 | 2022 | Akkar (Al-Mhamra), Lebanon |
| 7 | ERR11867513 | 14 | 10 | 2022 | Akkar (Al-Mhamra), Lebanon |
| 8 | ERR11867514 | 18 | 10 | 2022 | Akkar (Al-Abdeh), Lebanon |
| 9 | ERR11867515 | 18 | 10 | 2022 | Akkar (Bebnine), Lebanon |
| 10 | ERR11867516 | 18 | 10 | 2022 | Akkar (Bebnine), Lebanon |

*Figure 3 – Geocoder tool example input format*

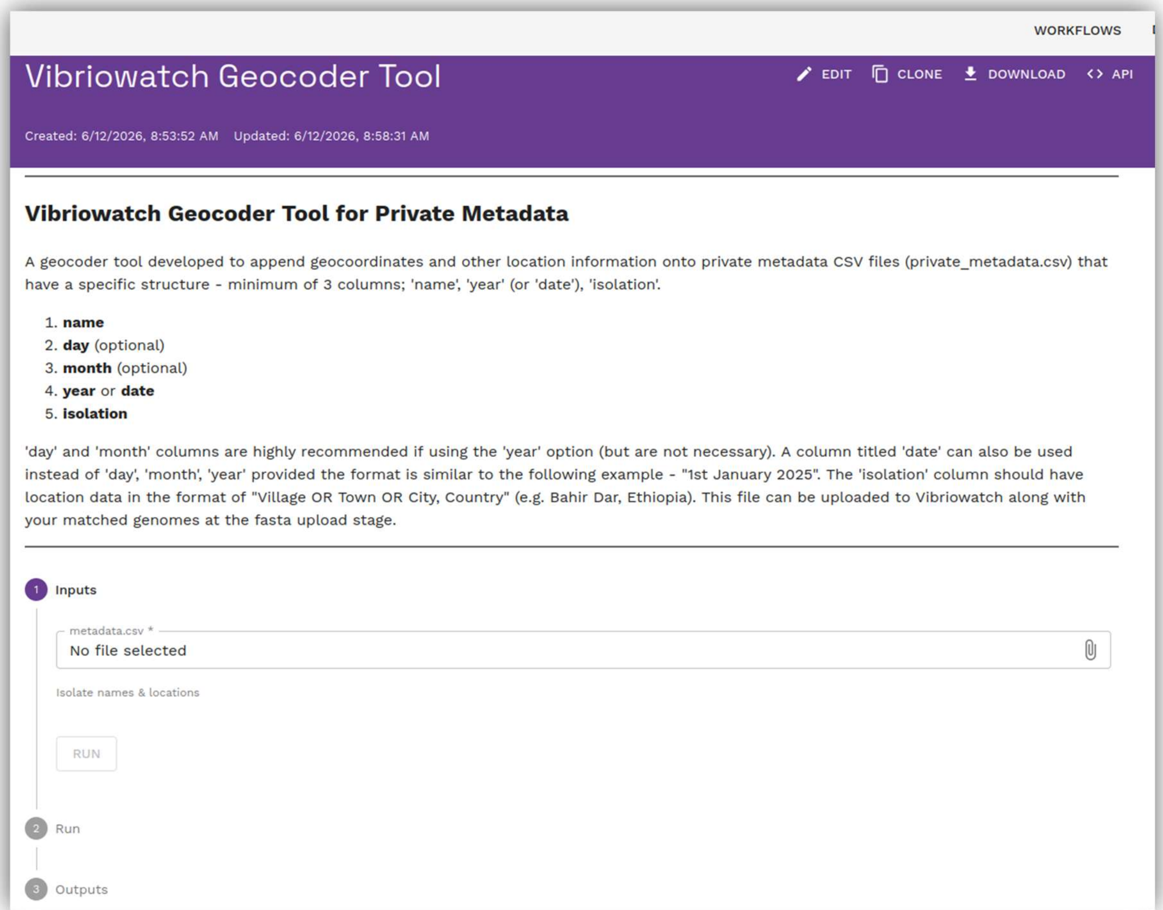



*Figure 4 – Geocoder Tool upload interface*

| | A | B | C | D | E | F | G | H | I | J | K | L | M |
|---|---|---|---|---|---|---|---|---|---|---|---|---|---|
| 1 | name | day | month | year | isolation | latitude | longitude | type | country code | city | continent | country | url |
| 2 | ERR11867508 | 16 | 10 | 2022 | Minieh-Danniyeh (Deir Amar), Lebanon | 33.83333 | 35.83333 | country | LB | | Asia | Lebanon | https://www.google. |
| 3 | ERR11867509 | 14 | 10 | 2022 | Minieh-Danniyeh (Ain Tineh), Lebanon | 33.83333 | 35.83333 | country | LB | | Asia | Lebanon | https://www.google. |
| 4 | ERR11867510 | 14 | 10 | 2022 | Tripoli (Beddawi), Lebanon | 34.43667 | 35.84972 | city | LB | Tripoli | Asia | Lebanon | https://www.google. |
| 5 | ERR11867511 | 14 | 10 | 2022 | Akkar (Bebnine), Lebanon | 34.54278 | 36.07972 | city | LB | | Asia | Lebanon | https://www.google. |
| 6 | ERR11867512 | 14 | 10 | 2022 | Akkar (Al-Mhamra), Lebanon | 34.54278 | 36.07972 | city | LB | | Asia | Lebanon | https://www.google. |
| 7 | ERR11867513 | 14 | 10 | 2022 | Akkar (Al-Mhamra), Lebanon | 34.54278 | 36.07972 | city | LB | | Asia | Lebanon | https://www.google. |
| 8 | ERR11867514 | 18 | 10 | 2022 | Akkar (Al-Abdeh), Lebanon | 34.54278 | 36.07972 | city | LB | | Asia | Lebanon | https://www.google. |
| 9 | ERR11867515 | 18 | 10 | 2022 | Akkar (Bebnine), Lebanon | 34.54278 | 36.07972 | city | LB | | Asia | Lebanon | https://www.google. |

*Figure 5 – Geocoder output with latitude/longitude columns appended*

*Table derived from the antimicrobials table on the Pathogenwatch Github page [https://github.com/pathogenwatch/amr-libraries/blob/main/antimicrobials.toml]; * VibReport derives its genotype call for co-trimoxazole by combining separate sulfamethoxazole and trimethoprim predictions (resistant only if both are).*

| | A | B | C | D | E | F | G | H |
|---|---|---|---|---|---|---|---|---|
| 1 | name | day | month | year | latitude | longitude | AMR PHENOTYPE TESTED | AMR PHENOTYPE |
| 2 | ERR11867508 | 16 | 10 | 2022 | 33.83333 | 35.83333 | DOX, CIP, AZM, TET, AMP, CHL | AMP, CHL, CIP, |
| 3 | ERR11867509 | 14 | 10 | 2022 | 33.83333 | 35.83333 | DOX, CIP, AZM, TET, AMP, CHL | AMP, CHL, CIP, |
| 4 | ERR11867510 | 14 | 10 | 2022 | 34.43667 | 35.84972 | DOX, CIP, AZM, TET, AMP, CHL | AMP, CHL, CIP, |
| 5 | ERR11867511 | 14 | 10 | 2022 | 34.54278 | 36.07972 | DOX, CIP, AZM, TET, AMP, CHL | AMP, CHL, CIP, AZM |
| 6 | ERR11867512 | 14 | 10 | 2022 | 34.54278 | 36.07972 | DOX, CIP, AZM, TET, AMP, CHL | AMP, CHL, CIP, AZM |
| 7 | ERR11867513 | 14 | 10 | 2022 | 34.54278 | 36.07972 | DOX, CIP, AZM, TET, AMP, CHL | AMP, CHL, CIP, |
| 8 | ERR11867514 | 18 | 10 | 2022 | 34.54278 | 36.07972 | DOX, CIP, AZM, TET, AMP, CHL | AMP, CHL, CIP, AZM |
| 9 | ERR11867515 | 18 | 10 | 2022 | 34.54278 | 36.07972 | DOX, CIP, AZM, TET, AMP, CHL | AMP, CHL, CIP, |
| 10 | ERR11867516 | 18 | 10 | 2022 | 34.54278 | 36.07972 | DOX, CIP, AZM, TET, AMP, CHL | AMP, CHL, CIP, DOX, TET |

*Figure 6 – Example private metadata file with optional AMR PHENOTYPE TESTED and AMR PHENOTYPE columns (NOTE: These AMR phenotype results for these genomes are not real and are just used for display purposes)*

#### Step 2: Upload Your Genomes and Metadata to Pathogenwatch

Now that you have created your private_metadata.csv file, you can commence your genome analysis in Pathogenwatch.

- Go to Pathogenwatch [https://pathogen.watch], log in, and click the UPLOAD tab.

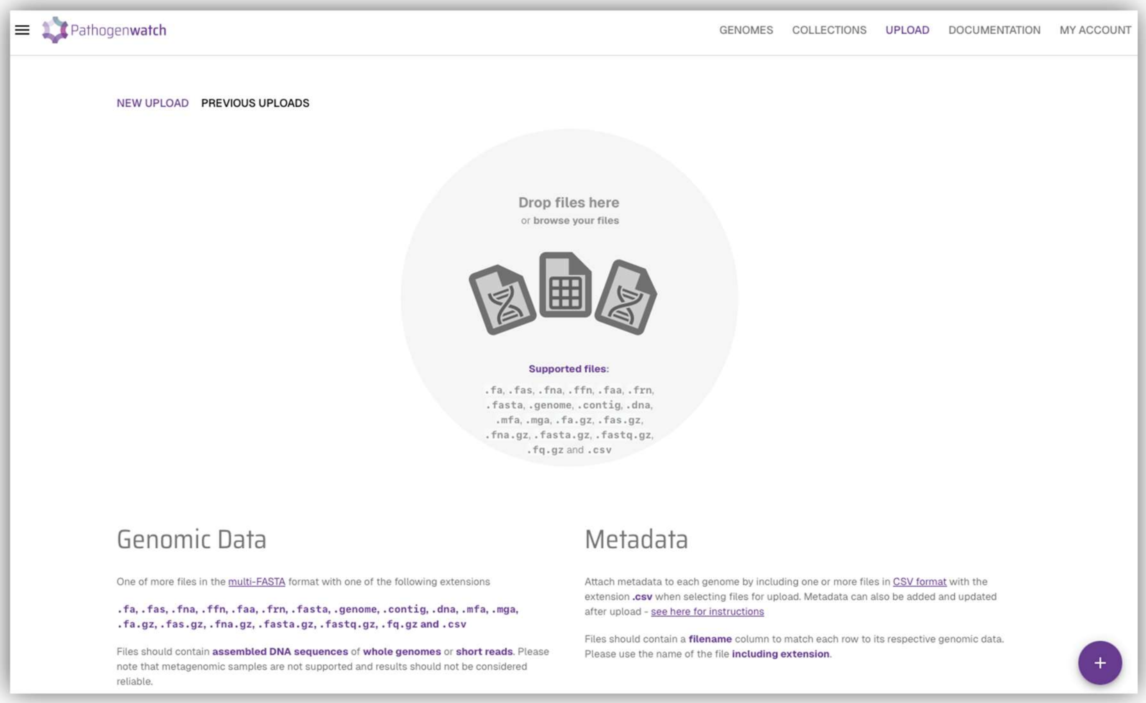


*Figure 7 – Pathogenwatch’s genome upload interface*

- Here you can drag and drop all of your genomes in at once. If you have created your ‘private_metadata.csv’ file correctly, you can drop it in here with your genomes – this will allow your isolates to render on the collection view map as seen in subsequent steps (although uploading your private metadata file to Pathogenwatch is not necessary for VibReport).

### **Step 3:** Wait for Analyses to Complete

Pathogenwatch will automatically detect *V. cholerae* and run all relevant analyses (AMR, PopPUNK, MLST, PlasmidFinder, Vista virulence, etc…). You will see a progress pie-chart updating in real time. Once all analyses are complete, click the flashing VIEW GENOMES link in the centre of the chart.

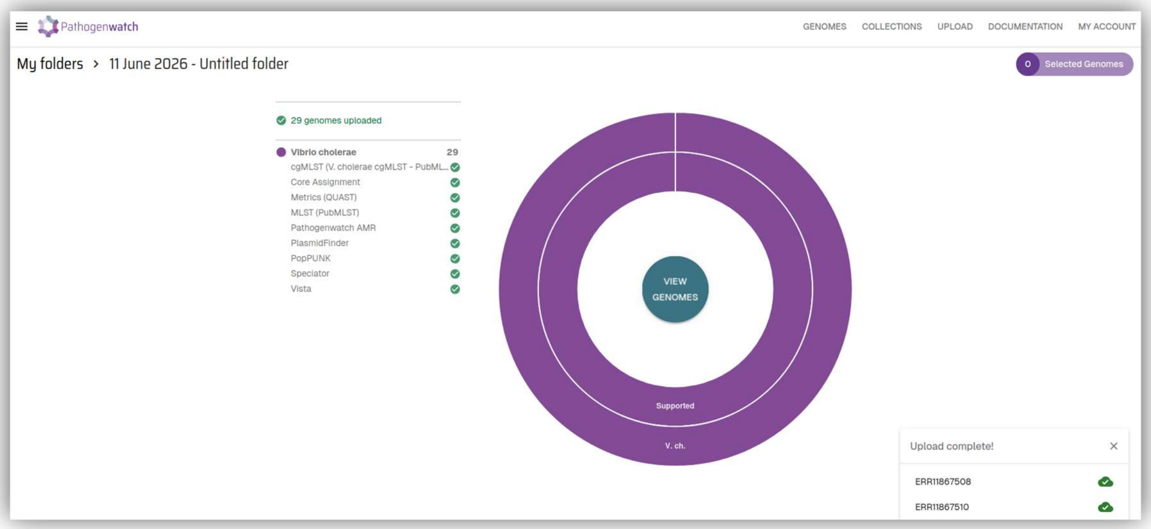


*Figure 8 – Analysis progress pie-chart & VIEW GENOMES link*

**Important:** Pathogenwatch currently only accepts genomes with less than 1500 contigs for analysis. If your genomes have > 1500 contigs, they will not advance to analysis.

### **Step 4:** Create a Collection

You should now see a list of your uploaded genomes. This view shows names, organism, and Owner (which should say ‘Me’). If you provided the private_metadata.csv file at upload you should see additional columns such as Country and/or Date.

**a)** Select all your genomes by ticking the checkbox next to the ‘Name’ column header (select ‘All in this project’).

**b)** Click ‘Selected Genomes’ and click ‘CREATE COLLECTION’ from the dropdown menu.

**c)** Give your collection a Title and Description, then click ‘SUBMIT’.

**Note:** If you get an error like ‘Your collection cannot be created at this time’, just try again – the servers can be busy sometimes.

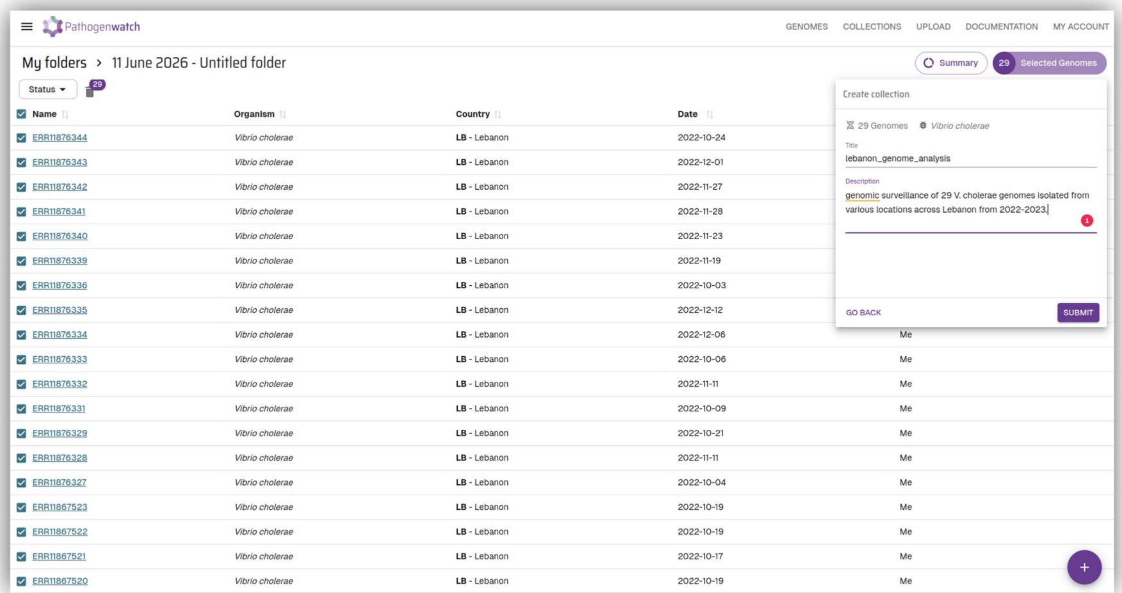


| Name | Organism | Country | Date | |
|---|---|---|---|---|
| ERR11876344 | *Vibrio cholerae* | **LB** - Lebanon | 2022-10-24 | |
| ERR11876343 | *Vibrio cholerae* | **LB** - Lebanon | 2022-12-01 | |
| ERR11876342 | *Vibrio cholerae* | **LB** - Lebanon | 2022-11-27 | |
| ERR11876341 | *Vibrio cholerae* | **LB** - Lebanon | 2022-11-28 | |
| ERR11876340 | *Vibrio cholerae* | **LB** - Lebanon | 2022-11-23 | |
| ERR11876339 | *Vibrio cholerae* | **LB** - Lebanon | 2022-11-19 | |
| ERR11876336 | *Vibrio cholerae* | **LB** - Lebanon | 2022-10-03 | |
| ERR11876335 | *Vibrio cholerae* | **LB** - Lebanon | 2022-12-12 | |
| ERR11876334 | *Vibrio cholerae* | **LB** - Lebanon | 2022-12-06 | Me |
| ERR11876333 | *Vibrio cholerae* | **LB** - Lebanon | 2022-10-06 | Me |
| ERR11876332 | *Vibrio cholerae* | **LB** - Lebanon | 2022-11-11 | Me |
| ERR11876331 | *Vibrio cholerae* | **LB** - Lebanon | 2022-10-09 | Me |
| ERR11876329 | *Vibrio cholerae* | **LB** - Lebanon | 2022-10-21 | Me |
| ERR11876328 | *Vibrio cholerae* | **LB** - Lebanon | 2022-11-11 | Me |
| ERR11876327 | *Vibrio cholerae* | **LB** - Lebanon | 2022-10-04 | Me |
| ERR11867523 | *Vibrio cholerae* | **LB** - Lebanon | 2022-10-19 | Me |
| ERR11867522 | *Vibrio cholerae* | **LB** - Lebanon | 2022-10-19 | Me |
| ERR11867521 | *Vibrio cholerae* | **LB** - Lebanon | 2022-10-17 | Me |
| ERR11867520 | *Vibrio cholerae* | **LB** - Lebanon | 2022-10-19 | Me |

*Figure 9 – Create collection dropdown menu*

#### Step 5: View Your Collection

Pathogenwatch should have redirected you to your newly-created collection – if not, click on ‘COLLECTIONS’ from the options at the top of the webpage and locate your Collection here. In Collection View, you should see a panel titled ‘Tree’ (top-left), a map (top-right), and a variety of data tables (bottom).

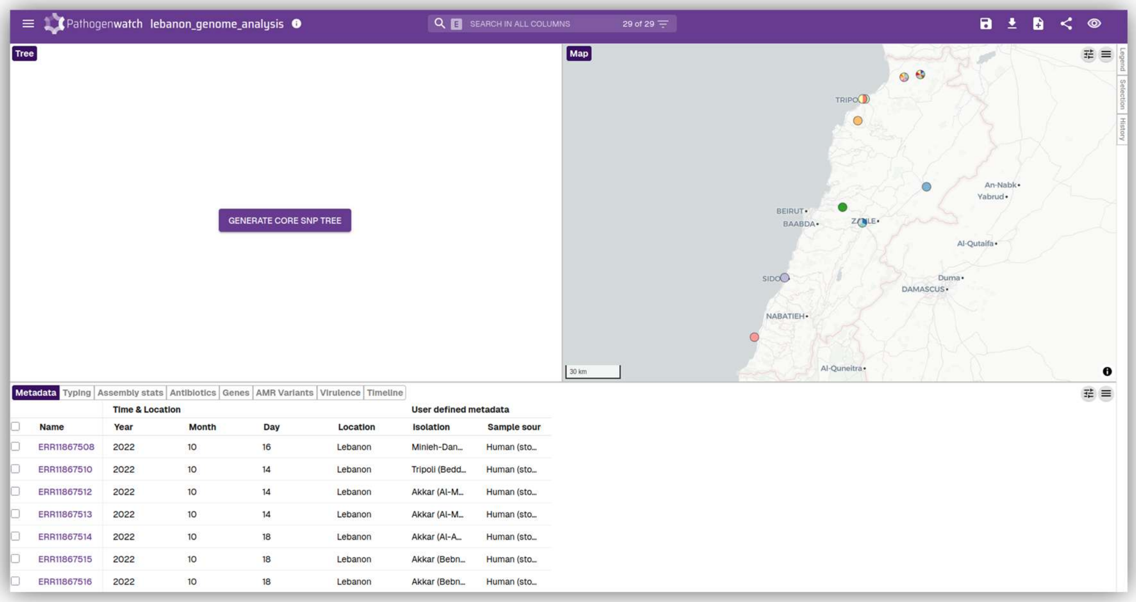


| | Time & Location | | | | User defined metadata | |
|---|---|---|---|---|---|---|
| **Name** | **Year** | **Month** | **Day** | **Location** | **Isolation** | **Sample sour** |
| ERR11867508 | 2022 | 10 | 16 | Lebanon | Minieh-Dan... | Human (sto... |
| ERR11867510 | 2022 | 10 | 14 | Lebanon | Tripoli (Bedd... | Human (sto... |
| ERR11867512 | 2022 | 10 | 14 | Lebanon | Akkar (Al-M... | Human (sto... |
| ERR11867513 | 2022 | 10 | 14 | Lebanon | Akkar (Al-M... | Human (sto... |
| ERR11867514 | 2022 | 10 | 18 | Lebanon | Akkar (Al-A... | Human (sto... |
| ERR11867515 | 2022 | 10 | 18 | Lebanon | Akkar (Bebn... | Human (sto... |
| ERR11867516 | 2022 | 10 | 18 | Lebanon | Akkar (Bebn... | Human (sto... |

*Figure 10 – Initial Collection View with tree, map, and data tables panels*

- Select ‘GENERATE CORE SNP TREE’ to generate a phylogenetic tree for your collection. This may take some minutes to complete.

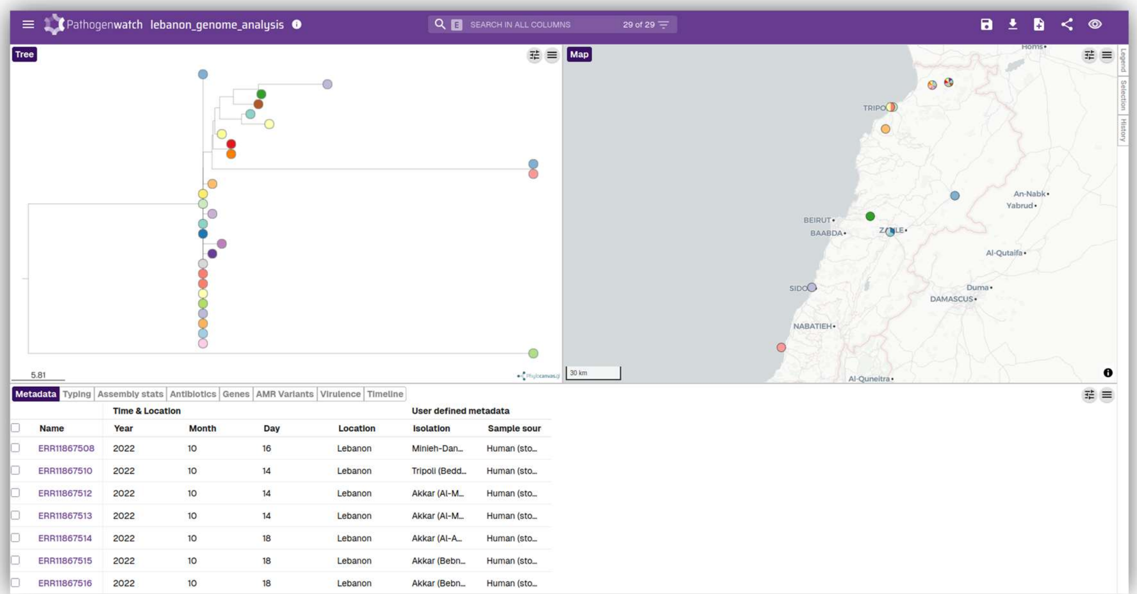



| | Time & Location | | | | User defined metadata | |
|---|---|---|---|---|---|---|
| **Name** | **Year** | **Month** | **Day** | **Location** | **Isolation** | **Sample sour** |
| ERR11867508 | 2022 | 10 | 16 | Lebanon | Minieh-Dan... | Human (sto... |
| ERR11867510 | 2022 | 10 | 14 | Lebanon | Tripoli (Bedd... | Human (sto... |
| ERR11867512 | 2022 | 10 | 14 | Lebanon | Akkar (Al-M... | Human (sto... |
| ERR11867513 | 2022 | 10 | 14 | Lebanon | Akkar (Al-M... | Human (sto... |
| ERR11867514 | 2022 | 10 | 18 | Lebanon | Akkar (Al-A... | Human (sto... |
| ERR11867515 | 2022 | 10 | 18 | Lebanon | Akkar (Bebn... | Human (sto... |
| ERR11867516 | 2022 | 10 | 18 | Lebanon | Akkar (Bebn... | Human (sto... |

*Figure 11 – The ‘GENERATE CORE SNP TREE’ button builds a phylogenetic tree for your collection of isolates*

#### Step 6: Download your Analysis Output Files from the Collection View

In your Collection View, you will see that there are browsable data tables on the lower half of your screen, arranged into various tabs. The files that we wish to download from here are the following ONLY;

- Typing
- Assembly Stats
- Antibiotics
- Genes (if present)
- AMR Variants (if present)
- Virulence

**How to Download:** On the top-right corner of each data table, you will see an options icon. When clicked, you should see three options;

- Hide unselected entries
- Reset column order
- Download as CSV

For each of the data tables listed above, please click on each independently and download as a CSV file.

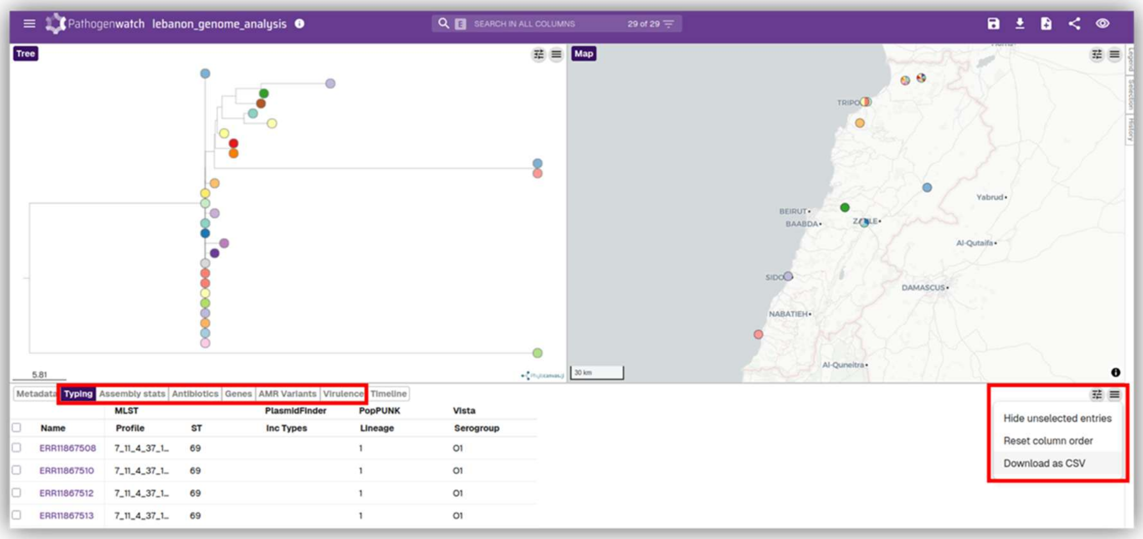


*Figure 12 – Files to download from the data tables tabs are highlighted. Please select ‘Download as CSV’ for each. Do not download the Metadata or Timeline data tables.*

Also in your collection view, you should see a download icon on the top-right of your screen. When selected, a dropdown menu will appear.

Please download ONLY the following four files from this dropdown menu – these files are highlighted in red boxes in Figure 13 below:

- MLST (Non-O1/O139 - PubMLST)
- PlasmidFinder
- Score matrix
- Difference Matrix

**Warning:** Do NOT download files that are not listed above. Some files have similar names but different formats (e.g. ‘Vista’ vs ‘Virulence’). Downloading the wrong file will cause upload errors in VibReport. Please make sure to ONLY download the files highlighted here.

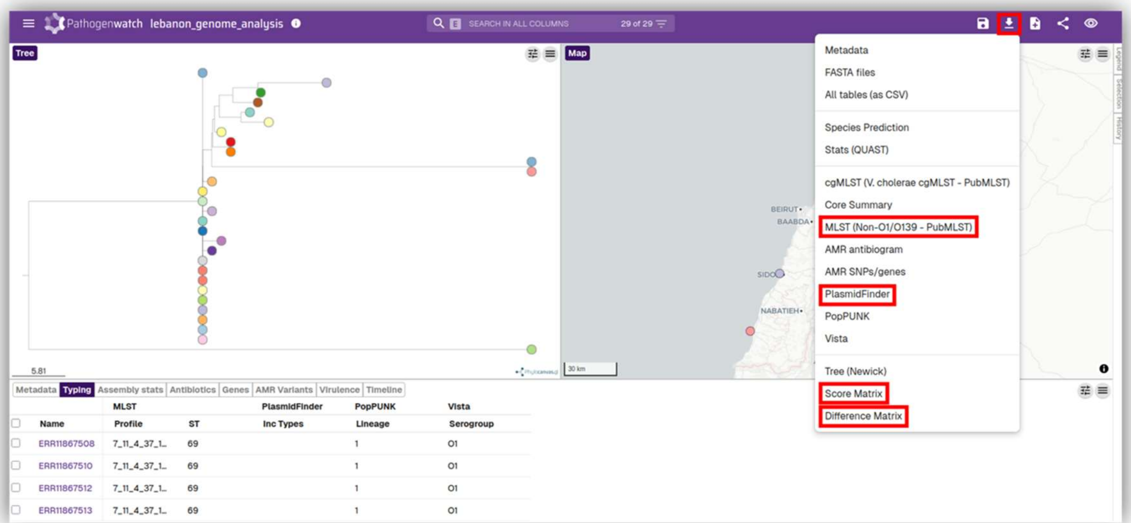


*Figure 13 – Collection view download menu – four required files are highlighted in red boxes for download*

#### Step 7: Build a Contextual Collection (for the Phylogenetic Tree)

VibReport needs a phylogenetic tree that places your isolates alongside their closest relatives. To create this, you will make a second collection.

##### 7a. Select a representative isolate

In your analysis collection, pick an isolate in the tree that has a short branch length when compared to others. Try to avoid the most divergent isolate (indicated by long branch lengths). Click on its name in the metadata (or typing) table to open its single-genome report, as seen in the example shown in Figure 14.

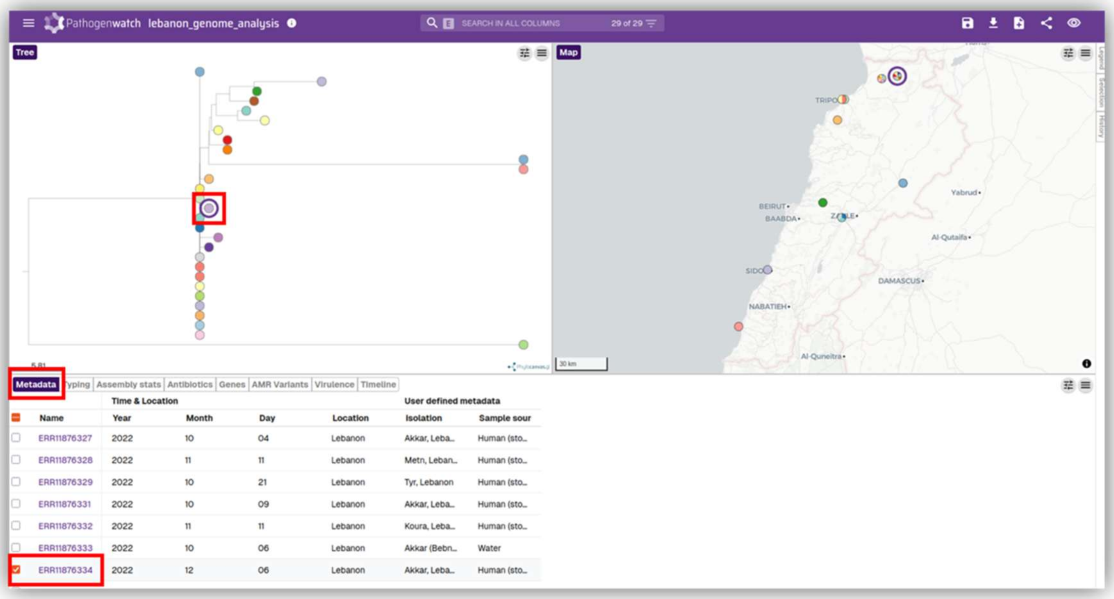


*Figure 14 – Selecting a representative isolate in the tree*

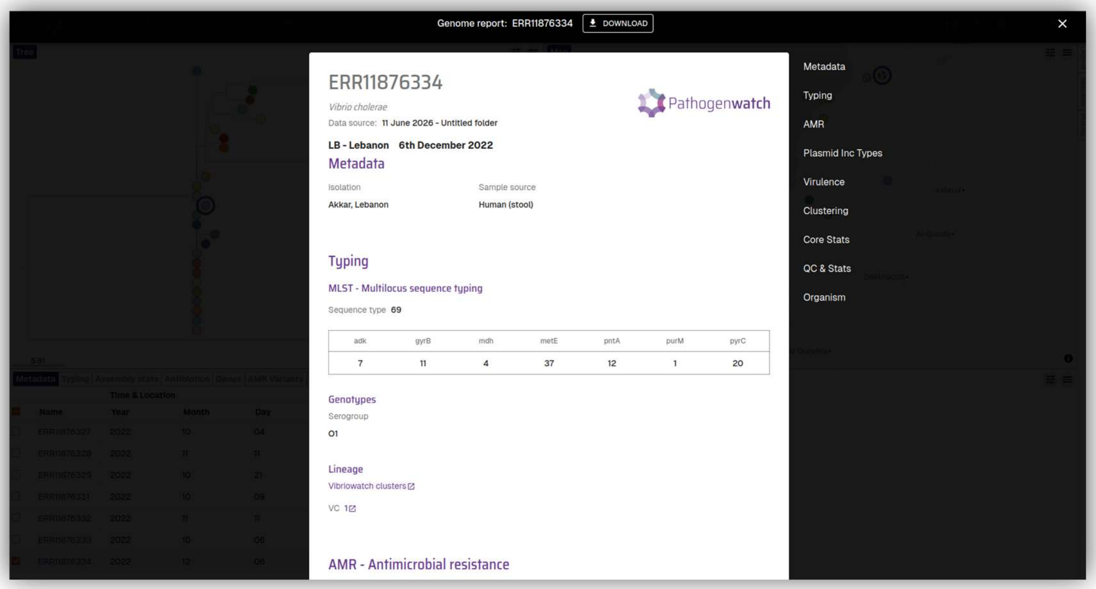


*Figure 15 – Single-genome report view*

#### 7b. Find closest relatives via Core Genome Clustering

Scroll down to the Core genome clustering section in the single-genome report and click ‘RUN CLUSTERING’. This may take a couple of minutes to run.

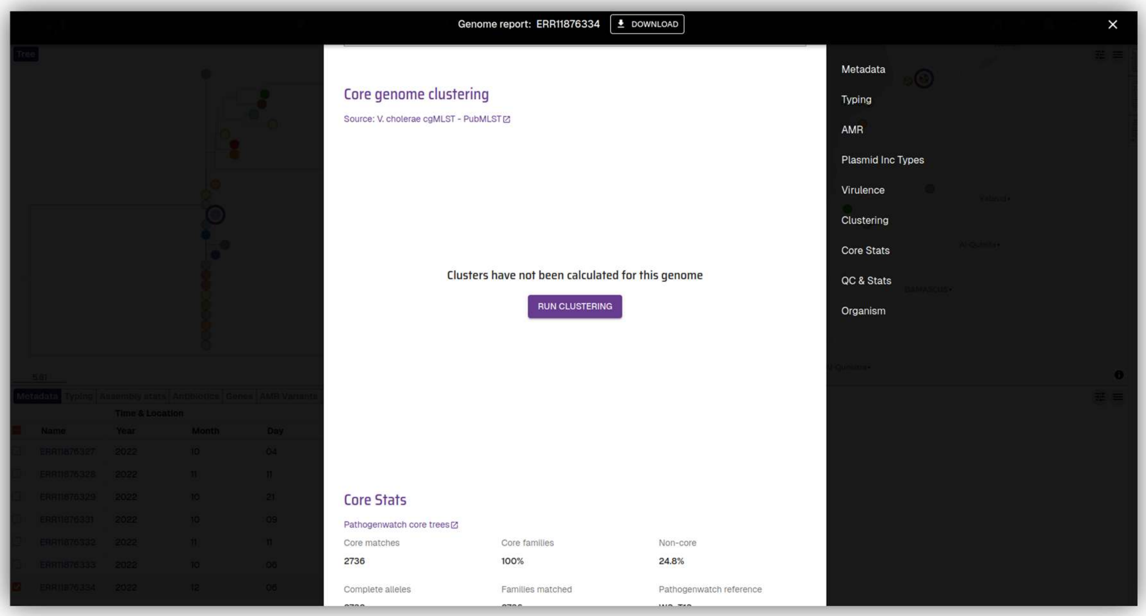


*Figure 16 – ‘RUN CLUSTERING’ option as seen in the Core genome clustering section in the single genome report*

Once its complete, select a threshold that gives you a manageable cluster of relatives (under ~1200 is fine – we can remove more unrelated isolates from the tree later). A lower threshold means you are including only the most closely related isolates to your genomes. In the example below (Figure 17), we will select ‘Cluster of 847 at threshold of 5’. Once it has re-clustered we can click ‘VIEW CLUSTER’.

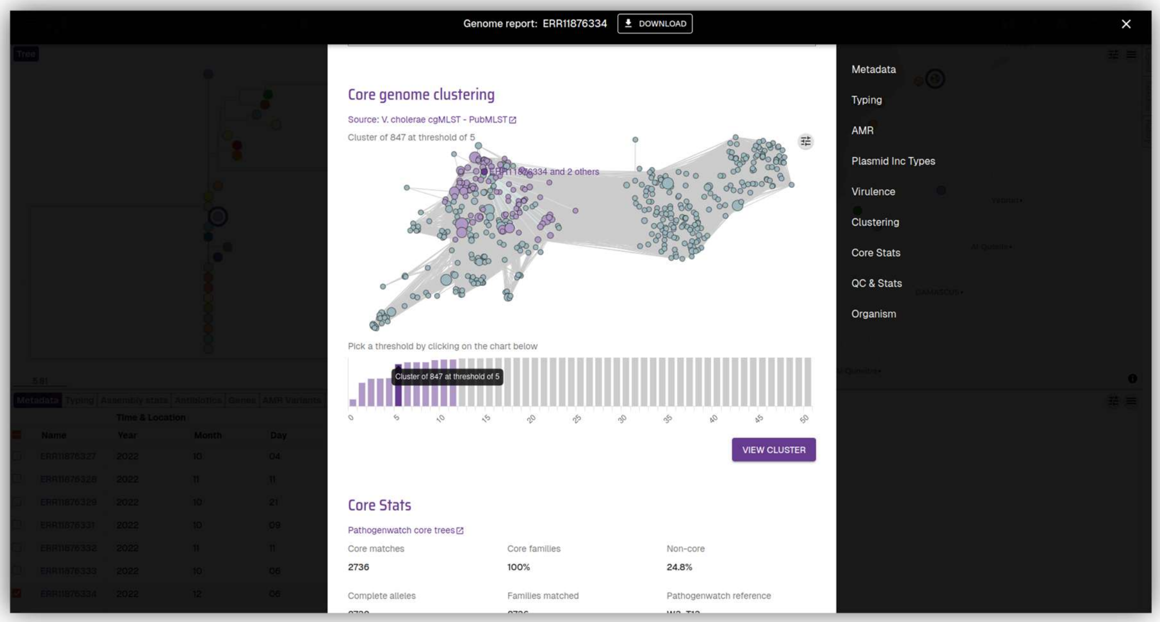


*Figure 17 – Core genome clustering threshold selection*

**Note:** Once you have clicked ‘VIEW CLUSTER’ Pathogenwatch will try to load your selected cluster. If it doesn’t load immediately, we recommend refreshing your browser.

Once Pathogenwatch has loaded, you should be met by the screen shown in Figure 18 below.

From here, we need to save our cluster of genomes into a new collection. To do this;

- click the empty checkbox beside ‘Name’ in the Metadata tab. This should select all genomes in the cluster.
- Then select ‘Save as new collection’ in the top-right of the screen.

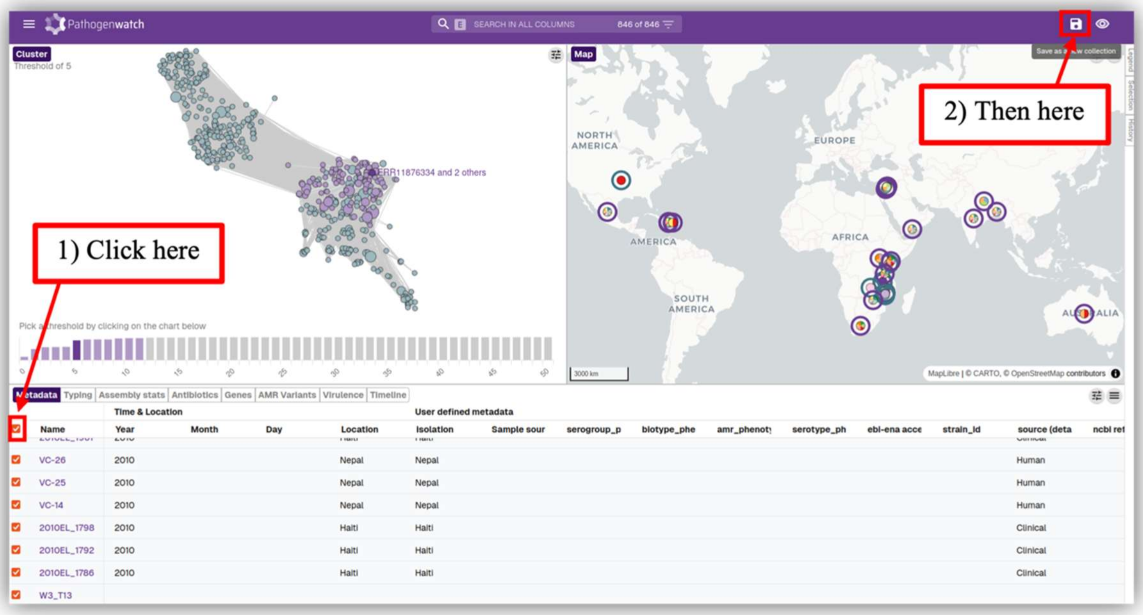



| | Time & Location | | | | User defined metadata | | | | | | | | | |
|---|---|---|---|---|---|---|---|---|---|---|---|---|---|---|
| Name | Year | Month | Day | Location | Isolation | Sample sour | serogroup_p | biotype_phe | amr_phenoty | serotype_ph | ebi-ena acce | strain_id | source (deta | ncbi ref |
| [illegible] | 2010 | | | Haiti | Haiti | | | | | | | | Clinical | |
| VC-26 | 2010 | | | Nepal | Nepal | | | | | | | | Human | |
| VC-25 | 2010 | | | Nepal | Nepal | | | | | | | | Human | |
| VC-14 | 2010 | | | Nepal | Nepal | | | | | | | | Human | |
| 2010EL_1798 | 2010 | | | Haiti | Haiti | | | | | | | | Clinical | |
| 2010EL_1792 | 2010 | | | Haiti | Haiti | | | | | | | | Clinical | |
| 2010EL_1786 | 2010 | | | Haiti | Haiti | | | | | | | | Clinical | |
| W3_T13 | | | | | | | | | | | | | | |

*Figure 18 – Genome list of closest relatives*

Pathogenwatch should have now directed you to a new Collection View. Now we can view what our contextual tree looks like for the first time. Click ‘GENERATE CORE SNP TREE’, like before, to generate your tree.

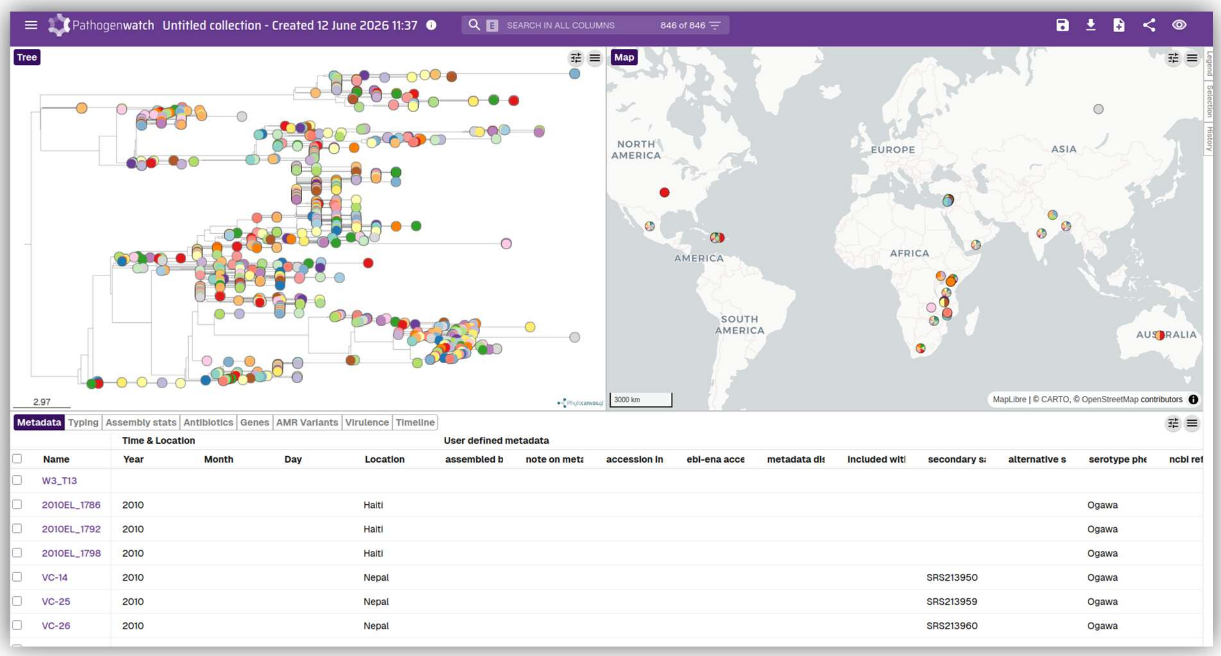



| | Time & Location | | | | User defined metadata | | | | | | | | | |
|---|---|---|---|---|---|---|---|---|---|---|---|---|---|---|
| Name | Year | Month | Day | Location | assembled b | note on meta | accession in | ebi-ena acce | metadata dis | included wit | secondary sa | alternative s | serotype phe | ncbi ref |
| W3_T13 | | | | | | | | | | | | | | |
| 2010EL_1786 | 2010 | | | Haiti | | | | | | | | | Ogawa | |
| 2010EL_1792 | 2010 | | | Haiti | | | | | | | | | Ogawa | |
| 2010EL_1798 | 2010 | | | Haiti | | | | | | | | | Ogawa | |
| VC-14 | 2010 | | | Nepal | | | | | | | SRS213950 | | Ogawa | |
| VC-25 | 2010 | | | Nepal | | | | | | | SRS213959 | | Ogawa | |
| VC-26 | 2010 | | | Nepal | | | | | | | SRS213960 | | Ogawa | |

*Figure 19 – Contextual Collection View with a phylogenetic tree containing analysis isolates as well as their closest relatives*

#### 7c. Check for Analysis Isolates in Contextual Collection

At this point, you may want to quickly check if all of the isolates in your analysis collection were included in the closest relatives cluster. To do so;

- return to the Pathogenwatch home page (you can click on the Pathogenwatch logo on the top-left of the screen)
- Click on ‘COLLECTION’. The top two collections listed here should be your named collection of analysis isolates that you created earlier as well as the contextual collection that you have just created (Untitled collection).
- Select the **‘List genomes in collection’** option when you hover over your contextual collection.

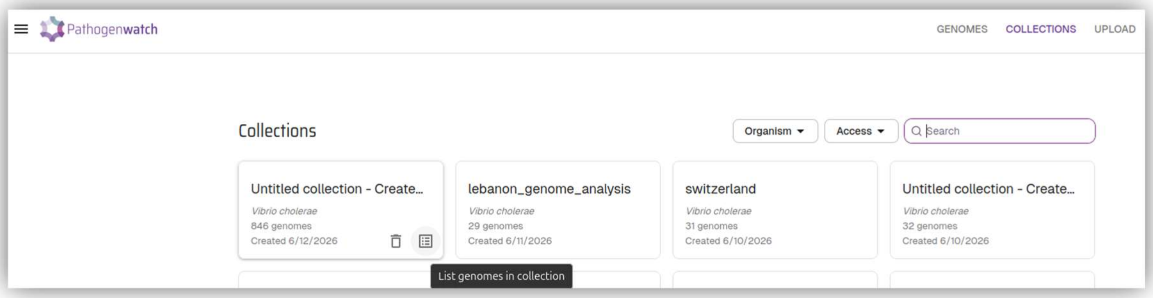


*Figure 20 – Hover over a collection to see the ‘List genomes in collection’ option*

- Select all genomes in the collection (click on the checkbox beside ‘Name’ and select ‘All in this search’).
- Return to the COLLECTIONS page and select ‘List genomes in collection’ for your analysis isolates.

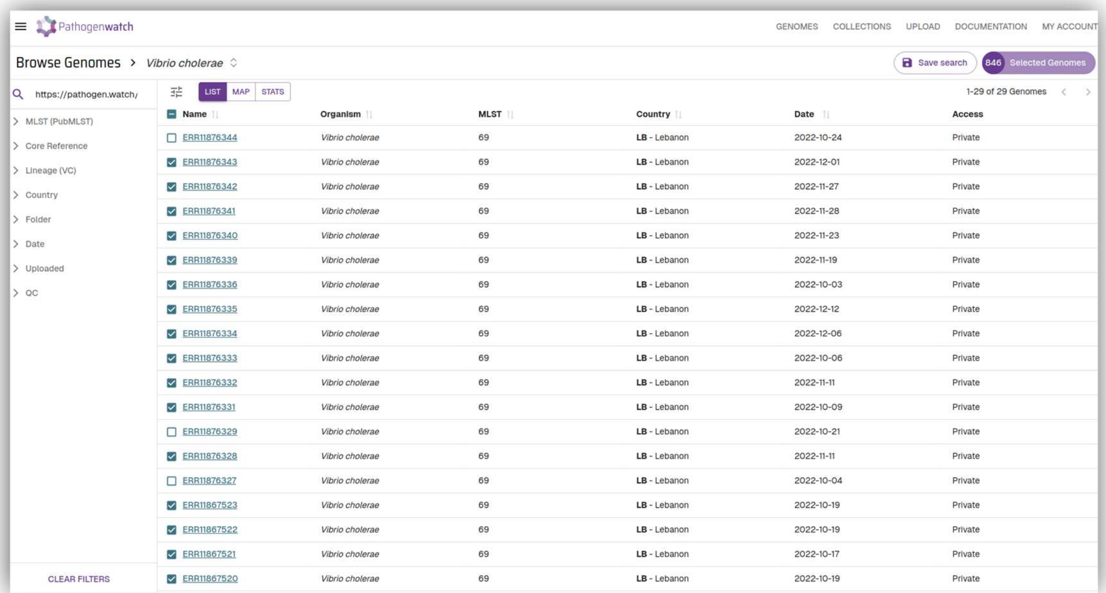


| | Name | Organism | MLST | Country | Date | Access |
|---|---|---|---|---|---|---|
| ☐ | ERR11876344 | *Vibrio cholerae* | 69 | **LB** - Lebanon | 2022-10-24 | Private |
| ☑ | ERR11876343 | *Vibrio cholerae* | 69 | **LB** - Lebanon | 2022-12-01 | Private |
| ☑ | ERR11876342 | *Vibrio cholerae* | 69 | **LB** - Lebanon | 2022-11-27 | Private |
| ☑ | ERR11876341 | *Vibrio cholerae* | 69 | **LB** - Lebanon | 2022-11-28 | Private |
| ☑ | ERR11876340 | *Vibrio cholerae* | 69 | **LB** - Lebanon | 2022-11-23 | Private |
| ☑ | ERR11876339 | *Vibrio cholerae* | 69 | **LB** - Lebanon | 2022-11-19 | Private |
| ☑ | ERR11876336 | *Vibrio cholerae* | 69 | **LB** - Lebanon | 2022-10-03 | Private |
| ☑ | ERR11876335 | *Vibrio cholerae* | 69 | **LB** - Lebanon | 2022-12-12 | Private |
| ☑ | ERR11876334 | *Vibrio cholerae* | 69 | **LB** - Lebanon | 2022-12-06 | Private |
| ☑ | ERR11876333 | *Vibrio cholerae* | 69 | **LB** - Lebanon | 2022-10-06 | Private |
| ☑ | ERR11876332 | *Vibrio cholerae* | 69 | **LB** - Lebanon | 2022-11-11 | Private |
| ☑ | ERR11876331 | *Vibrio cholerae* | 69 | **LB** - Lebanon | 2022-10-09 | Private |
| ☐ | ERR11876329 | *Vibrio cholerae* | 69 | **LB** - Lebanon | 2022-10-21 | Private |
| ☑ | ERR11876328 | *Vibrio cholerae* | 69 | **LB** - Lebanon | 2022-11-11 | Private |
| ☐ | ERR11876327 | *Vibrio cholerae* | 69 | **LB** - Lebanon | 2022-10-04 | Private |
| ☑ | ERR11867523 | *Vibrio cholerae* | 69 | **LB** - Lebanon | 2022-10-19 | Private |
| ☑ | ERR11867522 | *Vibrio cholerae* | 69 | **LB** - Lebanon | 2022-10-19 | Private |
| ☑ | ERR11867521 | *Vibrio cholerae* | 69 | **LB** - Lebanon | 2022-10-17 | Private |
| ☑ | ERR11867520 | *Vibrio cholerae* | 69 | **LB** - Lebanon | 2022-10-19 | Private |

*Figure 21 – Some of the analysis isolates here do not have ticked boxes indicating that they were not included in the selected cluster of closest relatives*

- As you can see from Figure 21, some of the analysis isolates were excluded from the selected core genome cluster.

**Note:** At this point, it is up to you how you want to build your tree. You can continue with the closest relatives collection that Pathogenwatch already created and exclude potentially phylogenetically-distinct isolates in your analysis collection.

OR you can add in all of your analysis isolates (and more from other collections if you wish) and create a new contextual collection in the same manner as before (by clicking ‘CREATE COLLECTION’ again). However, this option may risk obscuring some fine-scale genetic relationships in your phylogenetic tree.

The choice is yours!

- In this example, we have chosen to include all of the isolates in the analysis collection and proceed with the creation of a new contextual collection which we named ‘lebanon_contextual’, as per the screenshot in Figure 22 below.

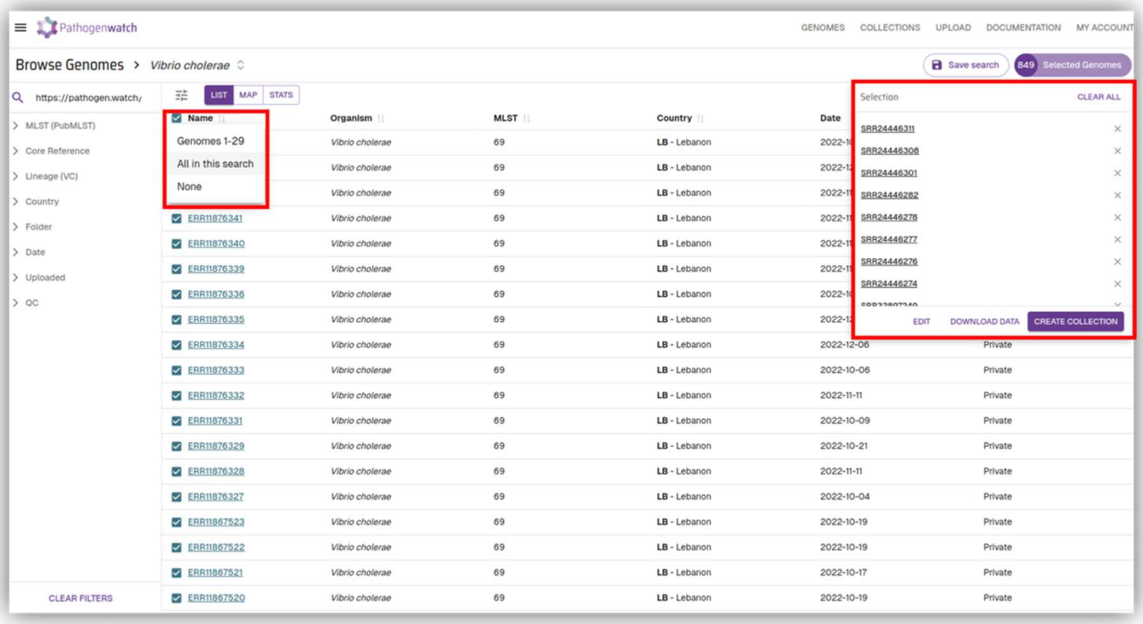


*Figure 22 – Creating the new contextual collection*

- As you can see from Figure 23, the tree shape has changed. This is due to the inclusion of the analysis isolates which were originally excluded from clustering due to being more phylogenetically distinct from all of the rest of the isolates.

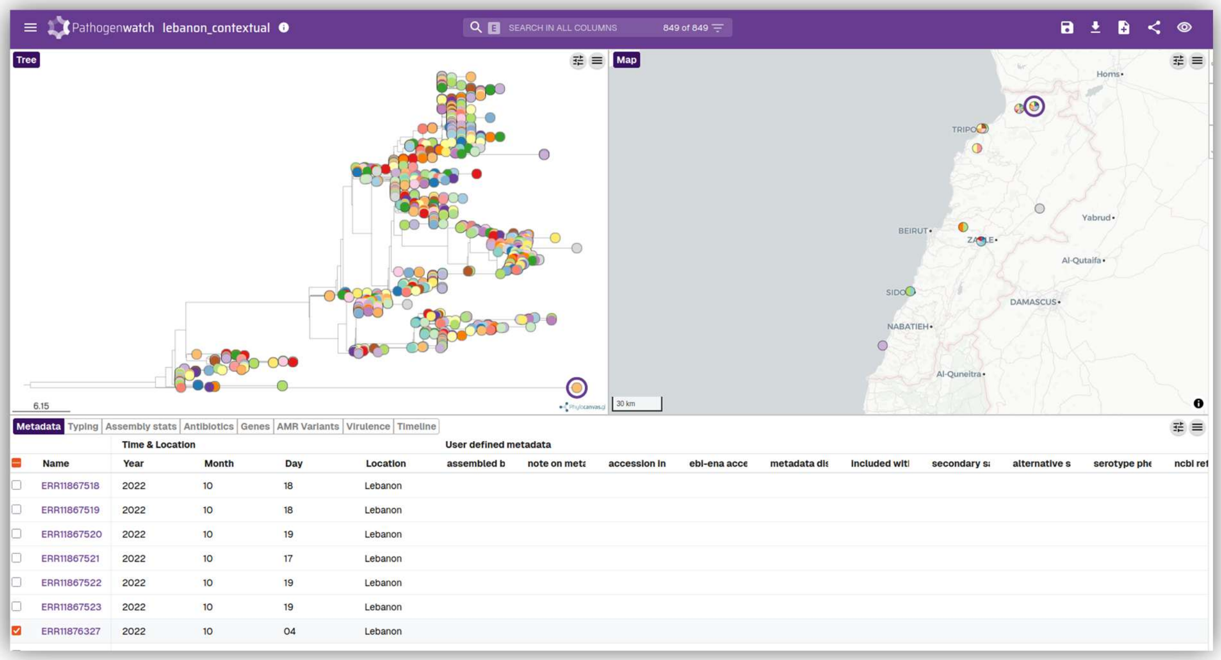


*Figure 23 – Contextual Collection View with an updated phylogenetic tree*

#### 7d. Refine your Tree

If you conclude that distantly-related isolates may be obscuring genetic relationships between other isolates in your tree, or even if you think you simply have too many contextual isolates in your collection, there are ways in which you can refine your phylogenetic tree.

- First, locate where exactly the isolates you care about are situated on the tree. An easy way to do this is to select the dots on the map where your analysis isolates are and this should result in them being highlighted in the tree.

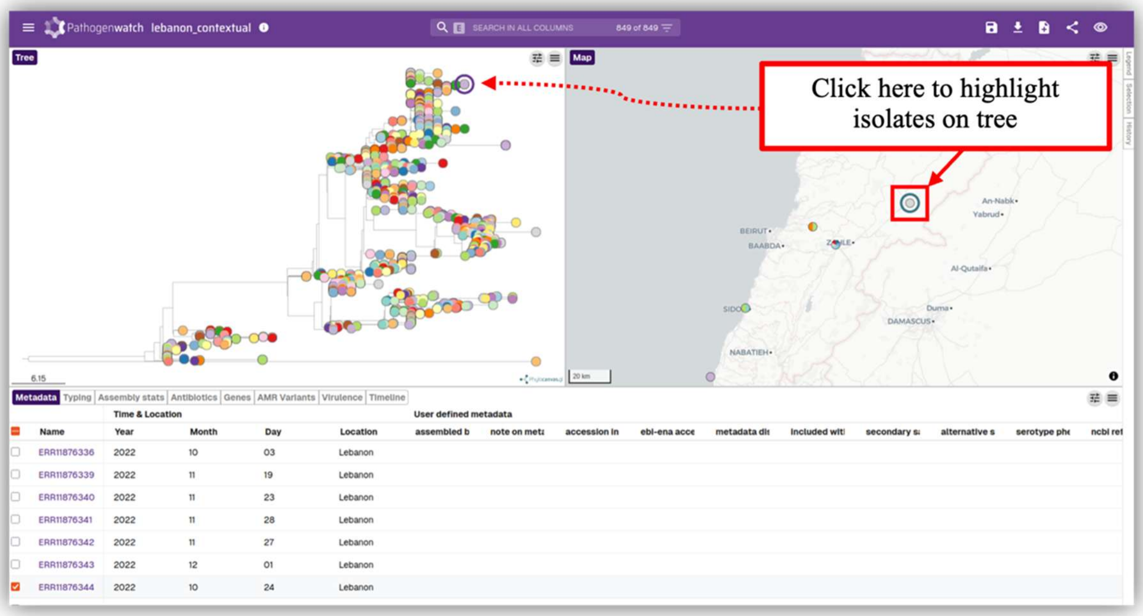


| | Time & Location | | | | User defined metadata | | | | | | | | | |
|---|---|---|---|---|---|---|---|---|---|---|---|---|---|---|
| Name | Year | Month | Day | Location | assembled b | note on meta | accession in | ebi-ena acce | metadata dis | included with | secondary sa | alternative s | serotype phe | ncbi ref |
| ERR11876336 | 2022 | 10 | 03 | Lebanon | | | | | | | | | | |
| ERR11876339 | 2022 | 11 | 19 | Lebanon | | | | | | | | | | |
| ERR11876340 | 2022 | 11 | 23 | Lebanon | | | | | | | | | | |
| ERR11876341 | 2022 | 11 | 28 | Lebanon | | | | | | | | | | |
| ERR11876342 | 2022 | 11 | 27 | Lebanon | | | | | | | | | | |
| ERR11876343 | 2022 | 12 | 01 | Lebanon | | | | | | | | | | |
| ERR11876344 | 2022 | 10 | 24 | Lebanon | | | | | | | | | | |

*Figure 24 – Locating analysis isolates in the contextual tree by clicking the points on the map*

- Next, move your curser down the branches of the tree towards the root until you arrive at a node which highlights (as purple branches) a subtree of isolates that you want to have as your final phylogenetic tree. This method does not highlight the isolates that you wish to exclude from your final tree (branches remain grey). An example of what this looks like is provided in Figure 25. The node should read something like the following: “Leaves in subtree: 756”.

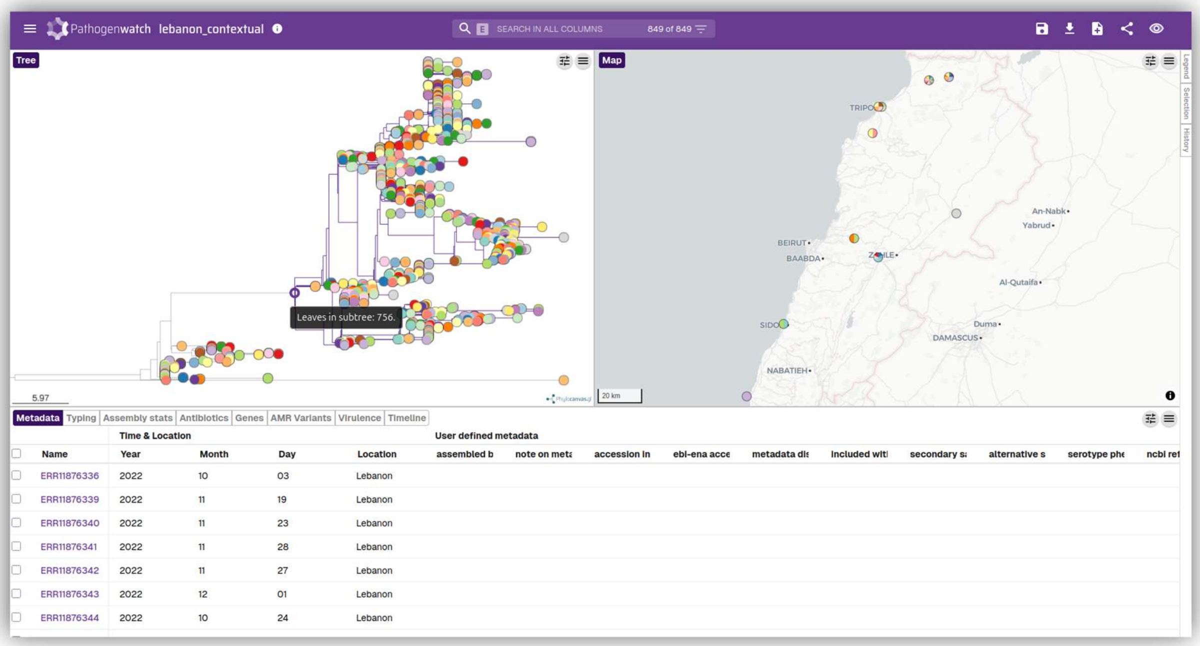


| | Time & Location | | | | User defined metadata | | | | | | | | | |
|---|---|---|---|---|---|---|---|---|---|---|---|---|---|---|
| Name | Year | Month | Day | Location | assembled b | note on meta | accession in | ebi-ena acce | metadata dis | included with | secondary sa | alternative s | serotype phe | ncbi ref |
| ERR11876336 | 2022 | 10 | 03 | Lebanon | | | | | | | | | | |
| ERR11876339 | 2022 | 11 | 19 | Lebanon | | | | | | | | | | |
| ERR11876340 | 2022 | 11 | 23 | Lebanon | | | | | | | | | | |
| ERR11876341 | 2022 | 11 | 28 | Lebanon | | | | | | | | | | |
| ERR11876342 | 2022 | 11 | 27 | Lebanon | | | | | | | | | | |
| ERR11876343 | 2022 | 12 | 01 | Lebanon | | | | | | | | | | |
| ERR11876344 | 2022 | 10 | 24 | Lebanon | | | | | | | | | | |

*Figure 25 – When hovering your cursor over a node, it specifies the number of leaves in the subtree represented by that node*

- Then right-click on the node. This should reveal a number of options, as per the screenshot in Figure 26 below. Select the ‘View Subtree’ option.

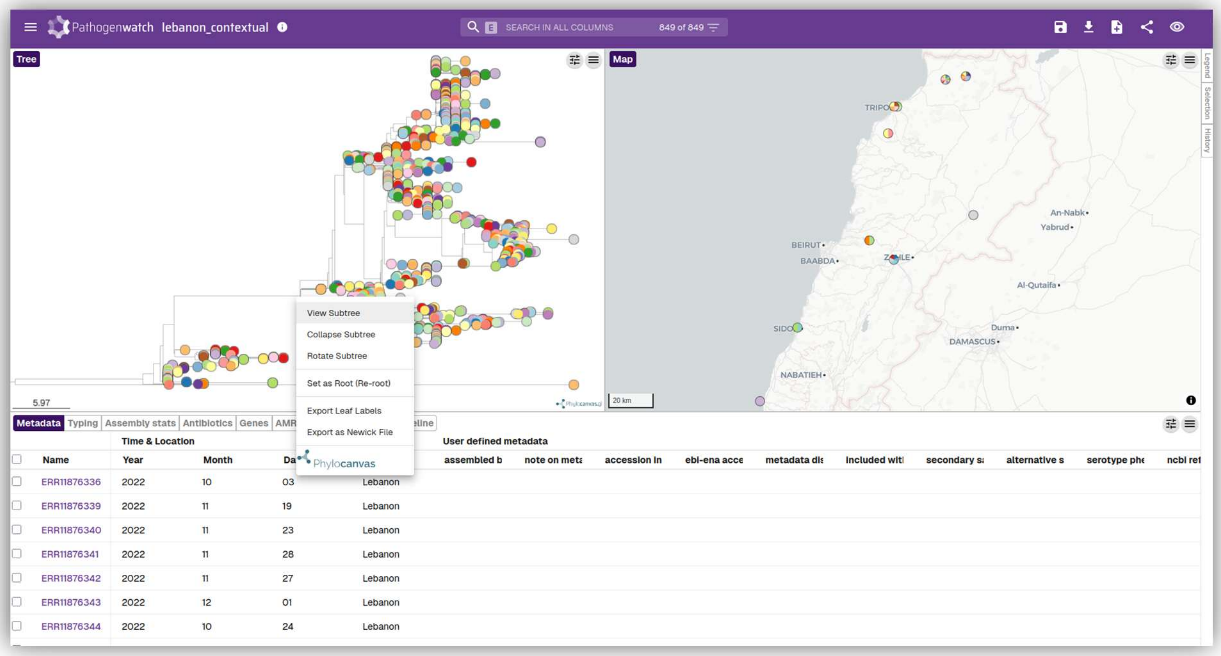


| | Time & Location | | | | User defined metadata | | | | | | | | | |
|---|---|---|---|---|---|---|---|---|---|---|---|---|---|---|
| Name | Year | Month | Da | [illegible] | assembled b | note on meta | accession in | ebi-ena acce | metadata dis | included with | secondary sa | alternative s | serotype phe | ncbi ref |
| ERR11876336 | 2022 | 10 | 03 | Lebanon | | | | | | | | | | |
| ERR11876339 | 2022 | 11 | 19 | Lebanon | | | | | | | | | | |
| ERR11876340 | 2022 | 11 | 23 | Lebanon | | | | | | | | | | |
| ERR11876341 | 2022 | 11 | 28 | Lebanon | | | | | | | | | | |
| ERR11876342 | 2022 | 11 | 27 | Lebanon | | | | | | | | | | |
| ERR11876343 | 2022 | 12 | 01 | Lebanon | | | | | | | | | | |
| ERR11876344 | 2022 | 10 | 24 | Lebanon | | | | | | | | | | |

*Figure 26 – Right-clicking on a node brings up a menu where users should select the ‘View Subtree’ option*

- Your tree should now only contain the isolates you are interested in displaying on your tree along with your preferred amount of contextual genomes.

When you are happy with your phylogenetic tree containing both your own analysis isolates as well as their contextual closest relatives, you can progress to the next step.

#### 7e. Download the final two files

From your final contextual collection, download the following files:

- **Metadata.csv** (this is your contextual tree metadata)
- **Tree.nwk** (this is your contextual phylogenetic tree)

Please download these files as outlined below:

- For the metadata file, select the ‘Metadata’ tab in the data tables display section and click ‘Download as CSV’ from the options box in the top-right corner of the table.
- For the Newick tree file, select a similar-looking options box in the top-right corner of the Tree panel. From the options listed, select ‘Download as Newick’.

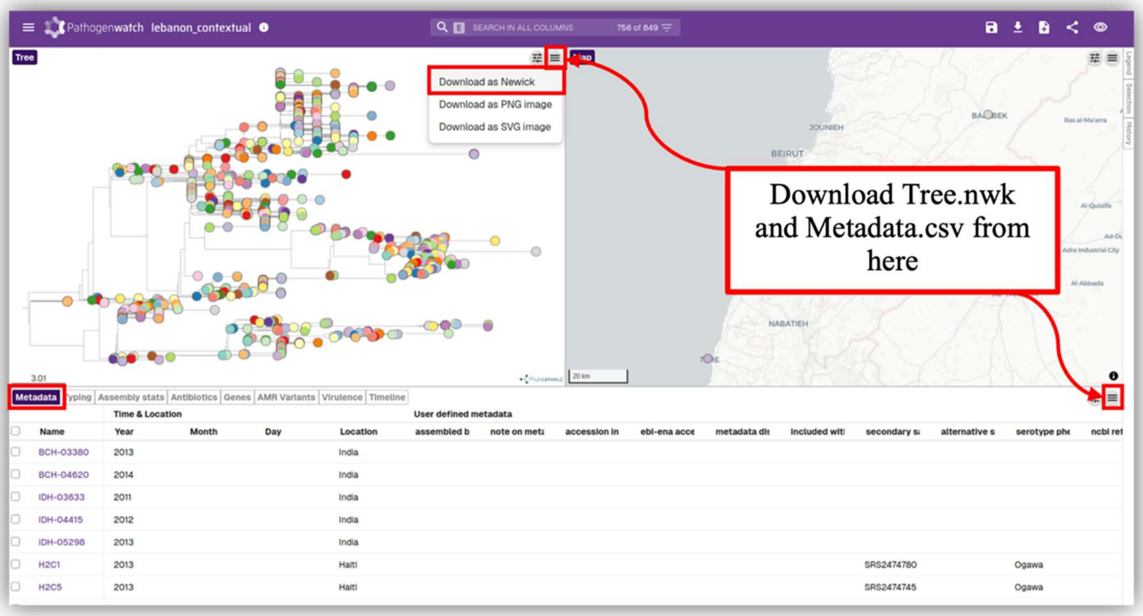


| | Time & Location | | | | User defined metadata | | | | | | | | | |
|---|---|---|---|---|---|---|---|---|---|---|---|---|---|---|
| Name | Year | Month | Day | Location | assembled b | note on meta | accession in | ebi-ena acce | metadata dis | included with | secondary sa | alternative s | serotype phe | ncbi ref |
| BCH-03380 | 2013 | | | India | | | | | | | | | | |
| BCH-04620 | 2014 | | | India | | | | | | | | | | |
| IDH-03633 | 2011 | | | India | | | | | | | | | | |
| IDH-04415 | 2012 | | | India | | | | | | | | | | |
| IDH-05298 | 2013 | | | India | | | | | | | | | | |
| H2C1 | 2013 | | | Haiti | | | | | | | SRS2474780 | | Ogawa | |
| H2C5 | 2013 | | | Haiti | | | | | | | SRS2474745 | | Ogawa | |

*Figure 27 – Downloading the tree and contextual metadata*

### Step 8: Check You Have All Required Files

You should now have a total of 13 files in your downloads (or twelve if AMR Genes / AMR Variants files were not available for download or eleven if both were unavailable). It is good practice to place all of these files into a single, suitably-named folder so you know which analysis they represent. Remember to place your private_metadata.csv file in the folder also. If any other files are missing from your downloads, retrace the steps above to find which one you missed.

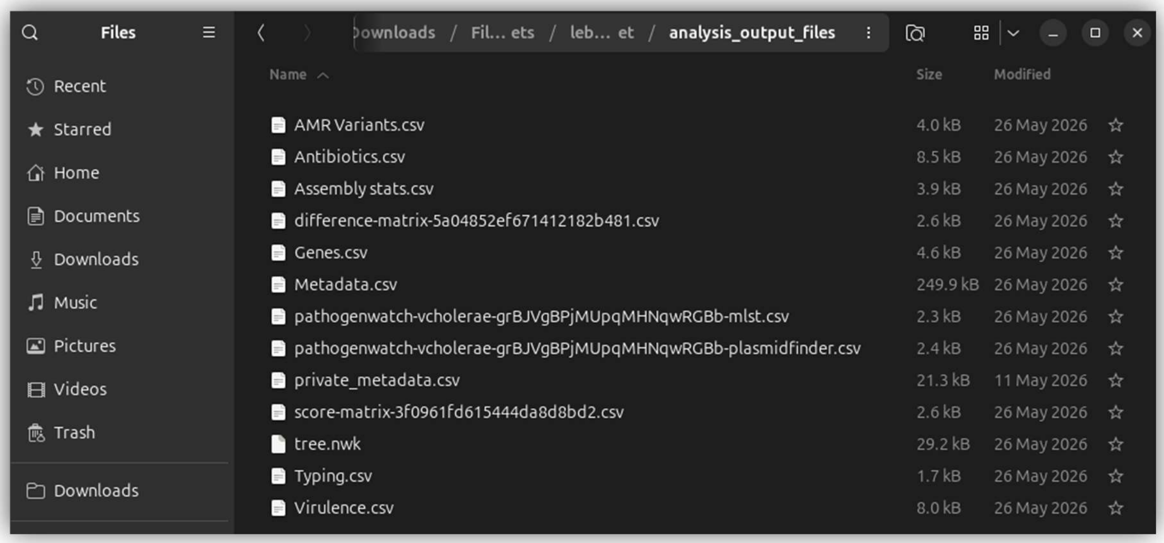


*Figure 28 – All 13 output files in a folder*

### Part B: Generating Reports in VibReport

Now that you have your input files, you are ready to use VibReport to generate your genomic report cards.

#### Step 9: Open VibReport

- **Web app:** go to VibReport [https://vibreport.vibriowatch.sanger.ac.uk/].
- **Docker Image:** run the Docker Image on your machine using Docker. Instructions are on GitHub [https://github.com/sanger-pathogens/VibReport].
- **Local (RStudio):** In a vanilla RStudio environment, make sure you have run the install_system_dependencies.sh and install_R_dependencies.R scripts first. Then open ui.R, server.R, global.R, or utils.R and click ‘Run App’.

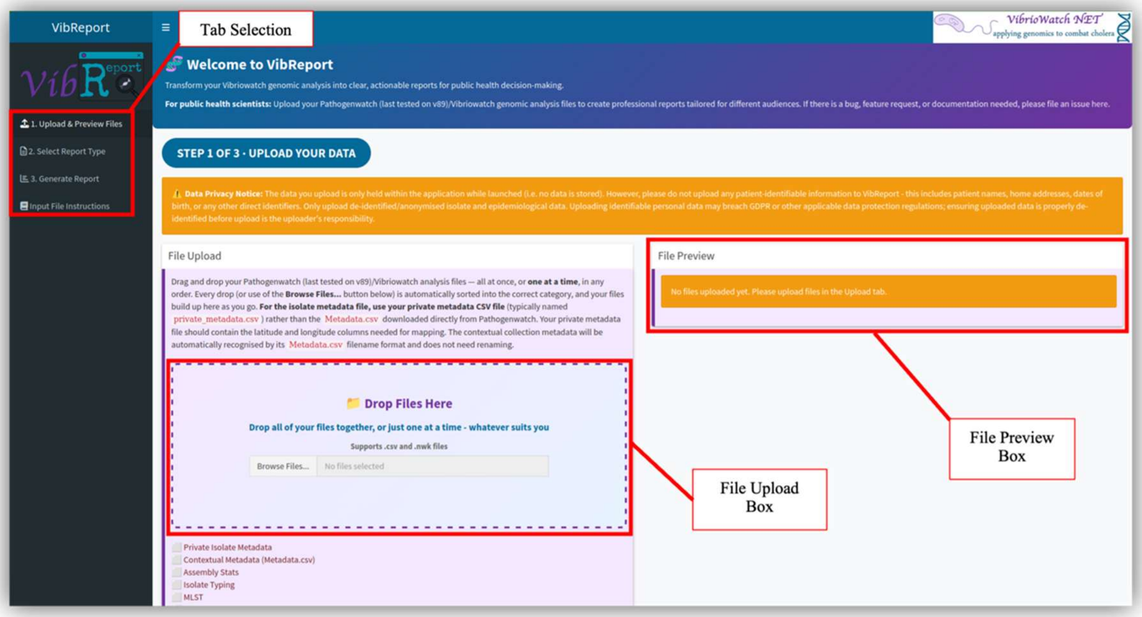


*Figure 29 – VibReport home screen*

#### Step 10: Upload Your Files (Tab 1: Upload & Preview Files)

The fastest method is to drag-and-drop all files at once into the File Upload box (you can use *ctrl+a* to select all files in your folder at once). VibReport will automatically sort them based on their filenames.

**Reminder:** Make sure your private metadata file is named ‘private_metadata.csv’!

After uploading, use the File Preview panel on the right to spot-check that each file landed in the correct slot.

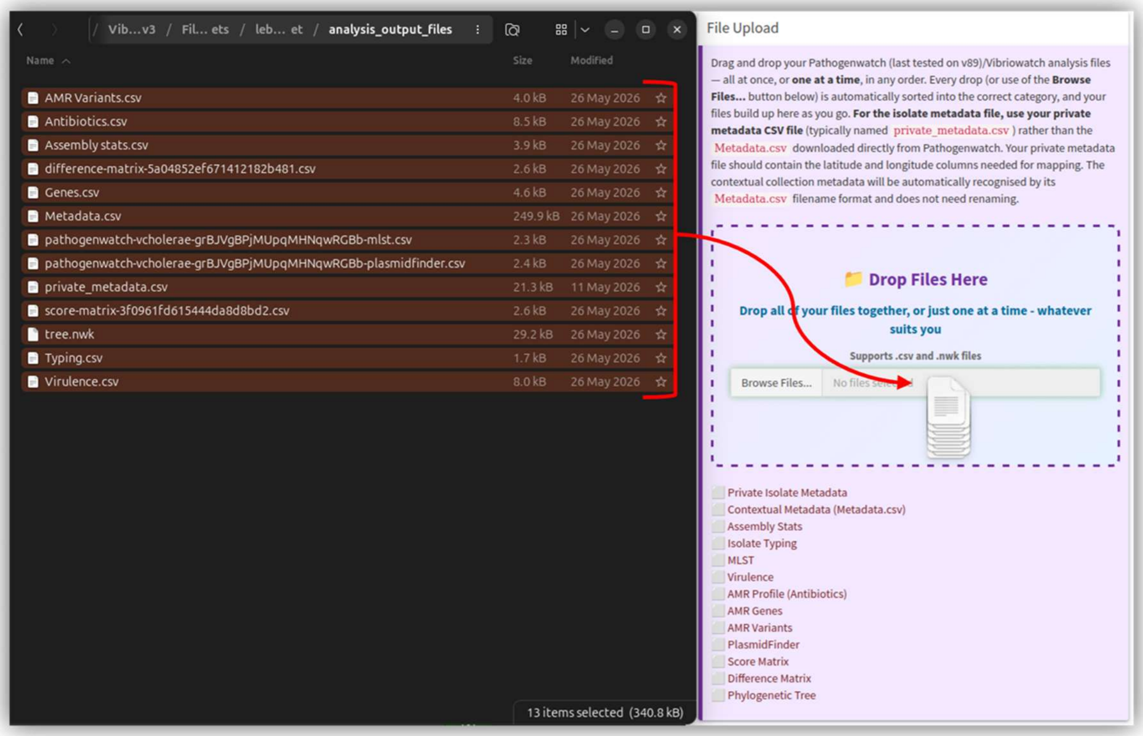


*Figure 30 – File Upload – drag and drop*

#### Step 11: Select Your Report Type (Tab 2: Select Report Type)

Choose one of the four report types:

- Level 1 Report (HTML)
- Level 2 Report (HTML)
- Level 3 Report (PDF)
- Executive summary report (PDF)

For the Level 3 and Executive summary reports (PDF), additional configuration options appear after selection:

- Country/Region name, Organisation name, and Team/Department name
- Custom header image (your institutional logo – PNG or JPEG, max 10 MB)
- **Level 3 only:** optional free-text custom Background/Context section and custom Conclusions section
- **Executive Summary only:** optional ‘Genomic Epidemiology’ bullet point and free-text ‘Additional Observations’ field

Click ‘Confirm Report Type & Continue’ to lock in your report type and move to the final tab.

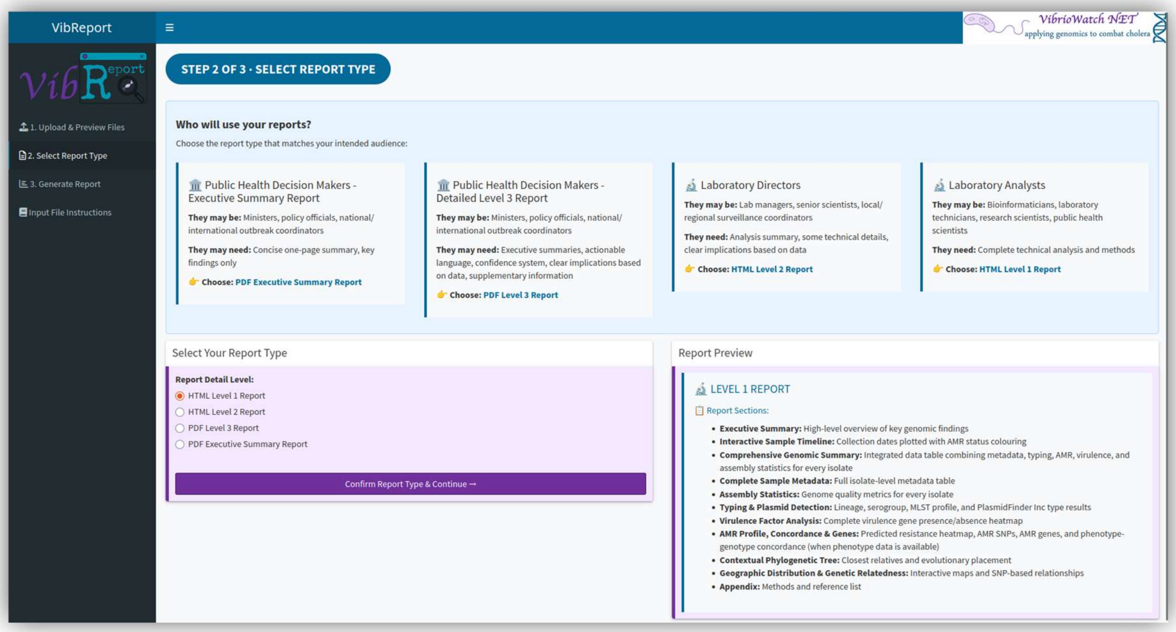


*Figure 31 – Level 1 Report option*

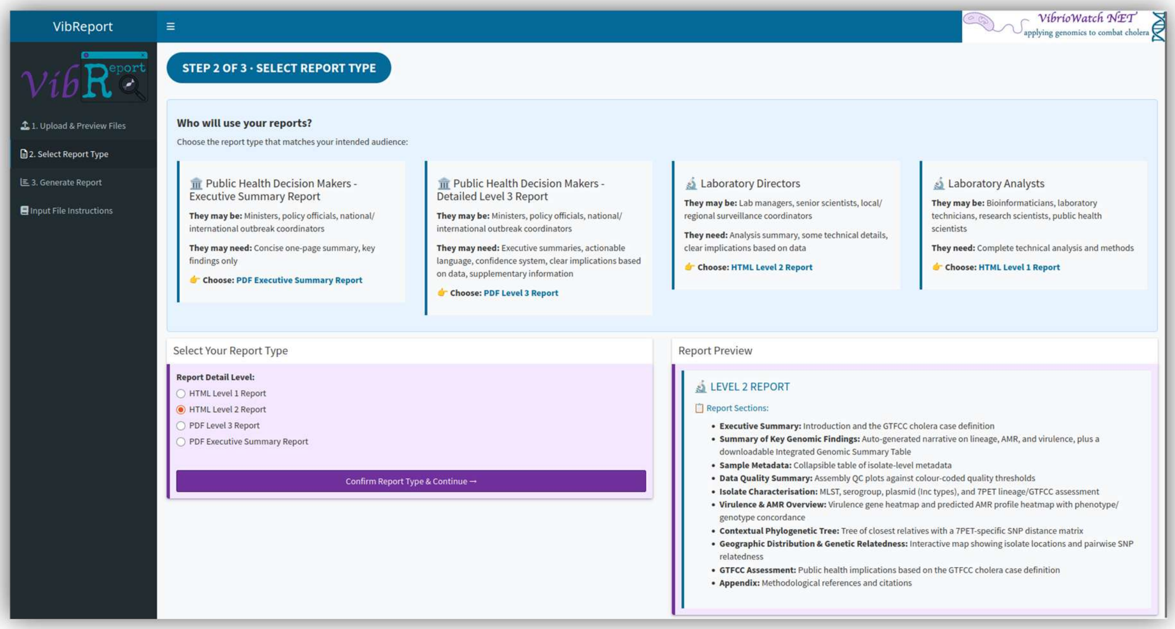


*Figure 32 – Level 2 Report option*

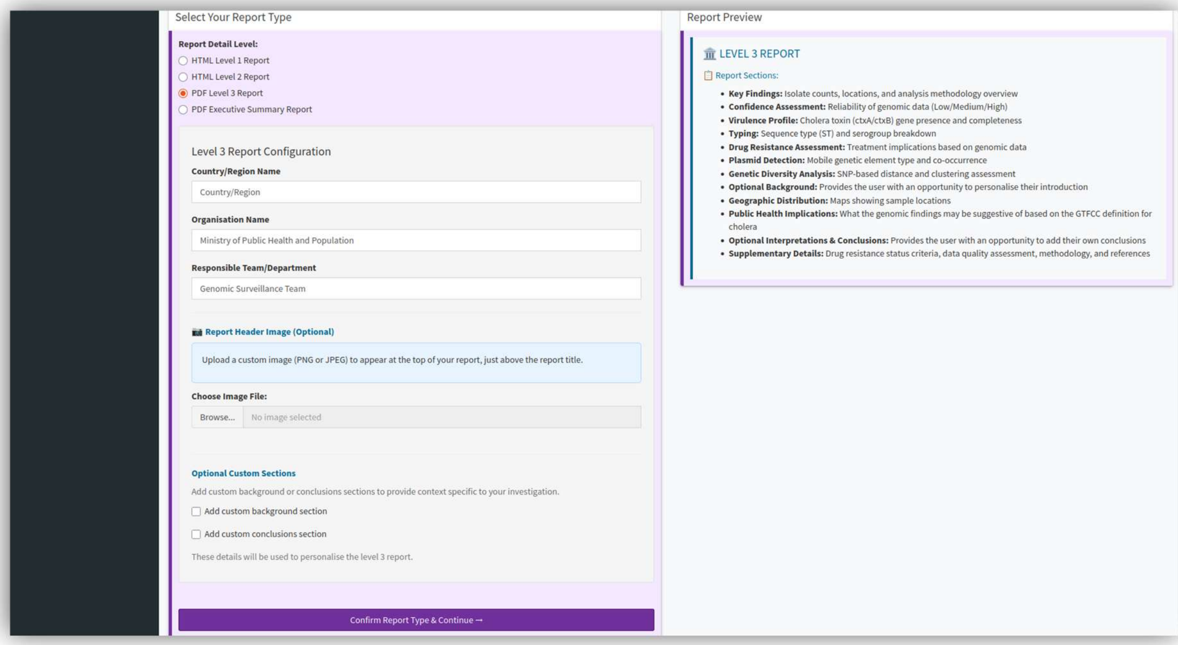


*Figure 33 – Level 3 Report option with custom sections*

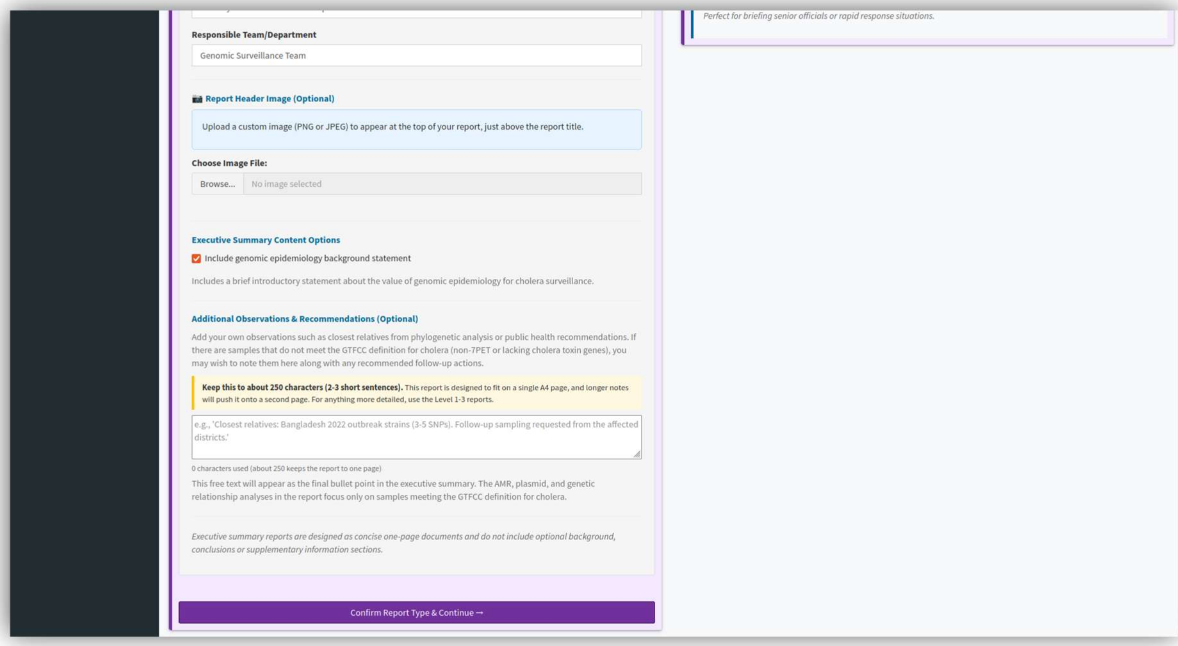


*Figure 34 – Executive Summary report option with further configuration options*

#### Step 12: Generate and Download Your Report (Tab 3: Generate Report)

**a)** Enter a report title and select the report date.

**b)** Click Generate Report.

**c)** Once rendering is complete, a download button will appear. Click it to save your report.

**Note:** Please be patient – the more samples in your analysis, the longer rendering may take. Please do not close the app while it is generating. When a report is generating the ‘Generate Report’ button will be unavailable.

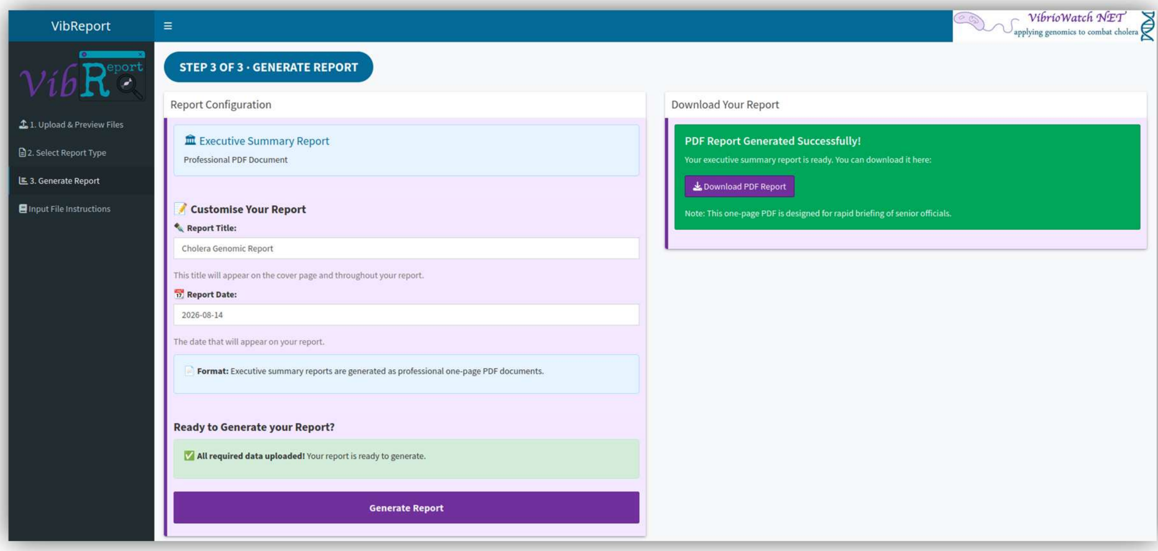


*Figure 35 – Generate Report tab with download ready*

### Troubleshooting

- **Files not auto-sorting on upload?** Check that your metadata file is named ‘private_metadata.csv’, and that your contextual metadata file is called ‘Metadata.csv’. Double check that you downloaded the correct files from the correct places (data tables display section vs. file downloads dropdown). Also, on some machines, when you download multiple files with the same name over and over, it can add numbers (e.g. Metadata(1).csv, Metadata(2).csv, etc…) – please ensure that you remove these numbers from the filenames.
- **Collection will not create?** Pathogenwatch servers can be busy. Please wait ~ five minutes and try again.
- **Report fails to generate?** Check the Upload tab for any missing files (the app will tell you which ones are missing). Ensure your private_metadata.csv has the required columns (name, year / date, latitude, longitude).
- **Tree looks odd (flat / no resolution)?** You may have non-7PET isolates in your collection which are obscuring fine-scale genomic relationships between clonal 7PET isolates. Recreate the contextual collection and remove distantly-related isolates.
- **Geocoder cannot find a location?** Check the spelling carefully. Try a larger nearby city if a small village is not recognised.
