## Supplementary material for "Automated genomic surveillance report cards to enable pathogen control and elimination exemplified by cholera": File S1: executive_summary_report.Rmd

````
---
title: "`r params$report_title`"
date: "`r format(as.Date(params$report_date), '%B %d, %Y')`"
papersize: a4
geometry:
  - left=1.5cm
  - right=1.5cm
  - top=1.5cm
  - bottom=1.5cm
  - includehead
  - includefoot
output: 
  pdf_document:
    includes:
      in_header: "header.tex"
    latex_engine: lualatex
    keep_tex: false
    fig_width: 7
    fig_height: 4
params:
  report_title: "Cholera Genomic Analysis - Executive Summary"
  report_date: !r Sys.Date()
  metadata: NULL
  tree_data: NULL
  tree_metadata: NULL
  country_name: "Country"
  organisation_name: "Ministry of Public Health and Population"
  advisor_name: "Genomic Surveillance Team"
  custom_header_image: NULL
  custom_header_image_name: NULL
  include_genomic_epi_background: TRUE
  additional_observations: ""
  sample_data:
    value:
      typing: NULL
      amr: NULL
      vir: NULL
      snp_matrix: NULL
      df_stats: NULL
      df_mlst: NULL
      score_matrix: NULL
      amr_genes: NULL
      snp_data: NULL
      df_inctyper: NULL
---

```{r setup, include=FALSE}
#################################
### EXECUTIVE REPORT TEMPLATE ###
#################################
#
#
# knitr setup.
knitr::opts_chunk$set(
  echo = FALSE, 
  warning = FALSE, 
  message = FALSE, 
  results = 'hide',  
  fig.align = 'center',
  fig.show = 'hold'
)


# load the libraries we need for this report.
suppressPackageStartupMessages({
  library(dplyr)
  library(ggplot2)
  library(knitr)
  library(janitor)
  library(tidyr)
  library(rnaturalearth)
  library(sf)
})


# source utils.R: knitr sets the working directory to this templates own directory, but utils.R lives one level up at the app root,
# so resolve the path properly & warn loudly if it genuinely cant be found.
utils_path <- Find(file.exists, c("utils.R",
                                  file.path("..", "utils.R"),
                                  file.path(dirname(getwd()), "utils.R")))
if (!is.null(utils_path)) {
  source(utils_path)
} else {
  warning("utils.R could not be located from ", getwd(),
          " - falling back to whatever definitions are already loaded in this R session.")
}


# need to globally suppress sf messages.    
options(sf_use_s2 = FALSE)         
sf::sf_use_s2(FALSE)        


# HELPER FUNCTIONS.
pluralise <- function(count, singular, plural = NULL) {
  if (is.null(plural)) {
    plural <- paste0(singular, "s")
  }
  if (count == 1) singular else plural
}


find_name_column <- function(df) {
  if (is.null(df)) return(NULL)
  possible_names <- c("name", "NAME", "Name", "genome_name", "Genome.Name", 
                      "Genome Name", "sample", "Sample", "id", "ID")
  for (col in possible_names) {
    if (col %in% names(df)) return(col)
  }
  cleaned_names <- tolower(gsub("[^a-z0-9]", "", names(df)))
  for (target in c("name", "genomename", "sample", "id")) {
    match_idx <- which(cleaned_names == target)
    if (length(match_idx) > 0) return(names(df)[match_idx[1]])
  }
  return(NULL)
}


# INITIAL DATA LOADING & PROCESSING.
df_metadata <- params$metadata %>% 
  clean_names() %>%
  add_parsed_dates()


total_samples_submitted <- nrow(df_metadata)


if (!exists("create_date_range_summary")) {
  create_date_range_summary <- function(df) {
    if ("parsed_date" %in% names(df)) {
      valid_dates <- df$parsed_date[!is.na(df$parsed_date)]
      if (length(valid_dates) > 0) {
        min_date <- min(valid_dates)
        max_date <- max(valid_dates)
        if (min_date == max_date) {
          return(format(min_date, '%d %B %Y'))
        } else {
          return(paste(format(min_date, '%d %B %Y'), "to", 
                      format(max_date, '%d %B %Y')))
        }
      }
    }
    return("Date range unavailable")
  }
}


date_range <- create_date_range_summary(df_metadata)


# GEOGRAPHIC ANALYSIS.
if (all(c("latitude", "longitude") %in% names(df_metadata))) {
  unique_coords <- df_metadata %>%
    filter(!is.na(latitude) & !is.na(longitude)) %>%
    filter(latitude >= -90 & latitude <= 90) %>%
    filter(longitude >= -180 & longitude <= 180) %>%
    distinct(latitude, longitude)
  n_unique_locations <- nrow(unique_coords)
  world <- ne_countries(scale = "medium", returnclass = "sf")
  get_country_from_coords <- function(lat, lon) {
    tryCatch({
      point <- st_point(c(lon, lat)) %>% st_sfc(crs = 4326)
      country_index <- st_intersects(point, world, sparse = FALSE)
      if (any(country_index)) {
        return(world$name[which(country_index)[1]])
      }
      # if theres no match, well try with small buffer for near-shore points (10km)
      point_buffered <- st_buffer(point, dist = 0.1)  
      country_index_buffered <- st_intersects(point_buffered, world, sparse = FALSE)
      if (any(country_index_buffered)) {
        return(world$name[which(country_index_buffered)[1]])
      }
      return(NA)
    }, error = function(e) { return(NA) })
  }
  unique_coords$country <- mapply(get_country_from_coords, 
                                  unique_coords$latitude, 
                                  unique_coords$longitude)
  countries <- unique(unique_coords$country[!is.na(unique_coords$country)])
  if (length(countries) == 0) {
    countries_list <- NULL  
  } else if (length(countries) == 1) {
    countries_list <- countries[1]
  } else if (length(countries) <= 3) {
    countries_list <- paste(countries, collapse = ", ")
  } else {
    countries_list <- paste0(length(countries), " countries")
  }
  unique_locations <- n_unique_locations
} else {
  unique_locations <- NA
  countries_list <- "location data unavailable"
}


# LOAD IN GENOMIC DATA.
df_typing <- params$sample_data$value$typing  
vir <- params$sample_data$value$vir
amr <- params$sample_data$value$amr
snp_matrix <- params$sample_data$value$snp_matrix
df_inctyper <- params$sample_data$value$df_inctyper
if (!is.null(df_typing)) {
  df_typing <- df_typing %>% clean_names()
}
# the GTFCC assessment needs both the lineage (typing file) and the cholera toxin genes (virulence file). If either is missing, the report
# must say the assessment wasnt possible rather than report "no isolates of concern".
gtfcc_missing_inputs <- c(
  if (is.null(df_typing) || nrow(df_typing) == 0) "Isolate Typing",
  if (is.null(vir) || nrow(vir) == 0) "Virulence"
)
gtfcc_assessable <- length(gtfcc_missing_inputs) == 0


# DATA QUALITY ASSESSMENT - PHASE 1: IDENTIFY FAILING SAMPLES:
# define the quality thresholds.
thresholds <- list(
  n50 = list(excellent = 250000, good = 150000),
  contigs = list(excellent = 700, good = 800),
  length = list(min_good = 3300000, max_good = 5300000, min_acceptable = 3100000, max_acceptable = 5500000),
  gc = list(min_good = 41.3, max_good = 48.6, min_acceptable = 40, max_acceptable = 50)
)


failing_samples <- character(0)
samples_passing_quality <- character(0)


if (!is.null(params$sample_data$value$df_stats)) {
  df_stats <- params$sample_data$value$df_stats
  total_samples_submitted <- nrow(df_stats)
  sample_name_col <- NULL
  possible_name_cols <- c("NAME", "name", "Name", "Sample", "sample", "ID", "id", "Genome.Name", "genome_name")
  for (col in possible_name_cols) {
    if (col %in% names(df_stats)) {
      sample_name_col <- col
      break
    }
  }
  if (is.null(sample_name_col)) {
    df_stats$Sample_ID <- paste0("Sample_", 1:nrow(df_stats))
    sample_name_col <- "Sample_ID"
  }
  genome_length_col <- if("GENOME LENGTH" %in% names(df_stats)) {
    "GENOME LENGTH"
  } else if("genome_length" %in% names(df_stats)) {
    "genome_length"
  } else {
    NULL
  }
  for (i in 1:nrow(df_stats)) {
    suboptimal_count <- 0
    if (!is.na(df_stats$N50[i]) && df_stats$N50[i] < thresholds$n50$good) {
      suboptimal_count <- suboptimal_count + 1
    }
    if ("NO. CONTIGS" %in% names(df_stats)) {
      if (!is.na(df_stats$`NO. CONTIGS`[i]) && df_stats$`NO. CONTIGS`[i] > thresholds$contigs$good) {
        suboptimal_count <- suboptimal_count + 1
      }
    }
    if (!is.null(genome_length_col) && !is.na(df_stats[[genome_length_col]][i])) {
      length_val <- df_stats[[genome_length_col]][i]
      if (length_val < thresholds$length$min_acceptable || length_val > thresholds$length$max_acceptable) {
        suboptimal_count <- suboptimal_count + 1
      }
    }
    if ("% GC CONTENT" %in% names(df_stats)) {
      if (!is.na(df_stats$`% GC CONTENT`[i])) {
        gc_val <- df_stats$`% GC CONTENT`[i]
        if (gc_val < thresholds$gc$min_acceptable || gc_val > thresholds$gc$max_acceptable) {
          suboptimal_count <- suboptimal_count + 1
        }
      }
    }
    if (suboptimal_count >= 3) {
      failing_samples <- c(failing_samples, df_stats[[sample_name_col]][i])
    } else {
      samples_passing_quality <- c(samples_passing_quality, df_stats[[sample_name_col]][i])
    }
  }
}


n_failing_samples <- length(failing_samples)
n_passing_samples <- total_samples_submitted - n_failing_samples
isolate_count <- n_passing_samples


# DATA QUALITY ASSESSMENT - PHASE 2: CALCULATE QUALITY SCORE ON PASSING SAMPLES:
data_quality_acceptable <- FALSE
assembly_quality_score <- 0
total_samples_assessed <- 0


if (!is.null(params$sample_data$value$df_stats) && length(samples_passing_quality) > 0) {
  df_stats <- params$sample_data$value$df_stats
  sample_name_col <- NULL
  possible_name_cols <- c("NAME", "name", "Name", "Sample", "sample", "ID", "id", "Genome.Name", "genome_name")
  for (col in possible_name_cols) {
    if (col %in% names(df_stats)) {
      sample_name_col <- col
      break
    }
  }
  if (is.null(sample_name_col)) {
    df_stats$Sample_ID <- paste0("Sample_", 1:nrow(df_stats))
    sample_name_col <- "Sample_ID"
  }
  df_stats_filtered <- df_stats %>% filter(.data[[sample_name_col]] %in% samples_passing_quality)
  total_samples_assessed <- nrow(df_stats_filtered)
  genome_length_col <- if("GENOME LENGTH" %in% names(df_stats_filtered)) {
    "GENOME LENGTH"
  } else if("genome_length" %in% names(df_stats_filtered)) {
    "genome_length"
  } else {
    NULL
  }
  if (total_samples_assessed > 0) {
    excellent_n50 <- sum(df_stats_filtered$N50 >= thresholds$n50$excellent, na.rm = TRUE)
    good_n50 <- sum(df_stats_filtered$N50 >= thresholds$n50$good & df_stats_filtered$N50 < thresholds$n50$excellent, na.rm = TRUE)
    poor_n50 <- sum(df_stats_filtered$N50 < thresholds$n50$good, na.rm = TRUE)
    n50_score <- (excellent_n50 * 1.0 + good_n50 * 0.5 + poor_n50 * 0.0) / total_samples_assessed
    excellent_contigs <- sum(df_stats_filtered$`NO. CONTIGS` <= thresholds$contigs$excellent, na.rm = TRUE)
    good_contigs <- sum(df_stats_filtered$`NO. CONTIGS` > thresholds$contigs$excellent & 
                        df_stats_filtered$`NO. CONTIGS` <= thresholds$contigs$good, na.rm = TRUE)
    poor_contigs <- sum(df_stats_filtered$`NO. CONTIGS` > thresholds$contigs$good, na.rm = TRUE)
    contigs_score <- (excellent_contigs * 1.0 + good_contigs * 0.5 + poor_contigs * 0.0) / total_samples_assessed
    if (!is.null(genome_length_col)) {
      valid_lengths <- df_stats_filtered[[genome_length_col]][!is.na(df_stats_filtered[[genome_length_col]])]
      good_length <- sum(valid_lengths >= thresholds$length$min_good & 
                         valid_lengths <= thresholds$length$max_good, na.rm = TRUE)
      acceptable_length <- sum((valid_lengths >= thresholds$length$min_acceptable & 
                               valid_lengths < thresholds$length$min_good) |
                              (valid_lengths > thresholds$length$max_good & 
                               valid_lengths <= thresholds$length$max_acceptable), na.rm = TRUE)
      poor_length <- sum(valid_lengths < thresholds$length$min_acceptable | 
                         valid_lengths > thresholds$length$max_acceptable, na.rm = TRUE)
      length_score <- if(length(valid_lengths) > 0) {
        (good_length * 1.0 + acceptable_length * 0.5 + poor_length * 0.0) / length(valid_lengths)
      } else { 0.5 }
    } else {
      length_score <- 0.5
    }
    good_gc <- sum(df_stats_filtered$`% GC CONTENT` >= thresholds$gc$min_good & 
                   df_stats_filtered$`% GC CONTENT` <= thresholds$gc$max_good, na.rm = TRUE)
    acceptable_gc <- sum((df_stats_filtered$`% GC CONTENT` >= thresholds$gc$min_acceptable & 
                         df_stats_filtered$`% GC CONTENT` < thresholds$gc$min_good) |
                        (df_stats_filtered$`% GC CONTENT` > thresholds$gc$max_good & 
                         df_stats_filtered$`% GC CONTENT` <= thresholds$gc$max_acceptable), na.rm = TRUE)
    poor_gc <- sum(df_stats_filtered$`% GC CONTENT` < thresholds$gc$min_acceptable | 
                   df_stats_filtered$`% GC CONTENT` > thresholds$gc$max_acceptable, na.rm = TRUE)
    gc_score <- (good_gc * 1.0 + acceptable_gc * 0.5 + poor_gc * 0.0) / total_samples_assessed
    
    assembly_quality_score <- round((n50_score + contigs_score + length_score + gc_score) / 4 * 3, 2)
    data_quality_acceptable <- assembly_quality_score >= 1.5
  }
}


# whether a quality assessment was possible at all is a separate question from whether it passed - assembly stats are techniacally an optional
# upload, and without them the score is 0 because nothing was measured. The banner reports the two states differently, as Level 3 does.
quality_data_available <- total_samples_assessed > 0


# FILTER DATA TO SAMPLES MEETING QUALITY THRESHOLDS.
df_typing_filtered <- df_typing
if (!is.null(df_typing) && length(samples_passing_quality) > 0 && n_failing_samples > 0) {
  name_col <- find_name_column(df_typing)
  if (!is.null(name_col)) {
    df_typing_filtered <- df_typing %>% filter(.data[[name_col]] %in% samples_passing_quality)
  }
}


vir_filtered <- vir
if (!is.null(vir) && length(samples_passing_quality) > 0 && n_failing_samples > 0) {
  name_col <- find_name_column(vir)
  if (!is.null(name_col)) {
    vir_filtered <- vir %>% filter(.data[[name_col]] %in% samples_passing_quality)
  }
}


# GTFCC ASSESSMENT - IDENTIFY WHICH SAMPLES MEET THE DEFINITION.
gtfcc_meeting_samples <- character(0)
non_gtfcc_samples <- character(0)


if (exists("enhanced_gtfcc_lineage_assessment") && !is.null(df_typing_filtered)) {
  enhanced_results <- enhanced_gtfcc_lineage_assessment(df_typing_filtered, vir_filtered)
  if (!is.null(enhanced_results) && length(enhanced_results$detailed_results) > 0) {
    for (isolate_name in names(enhanced_results$detailed_results)) {
      isolate_data <- enhanced_results$detailed_results[[isolate_name]]
      # check if this isolate has complete cholera toxin genes (ctxA + ctxB).
      has_complete_toxigenic <- (!is.null(isolate_data$supporting_markers) && 
                                !is.null(isolate_data$supporting_markers$has_toxigenic) && 
                                isolate_data$supporting_markers$has_toxigenic)
      # now apply the inclusion criteria:
      # only count as GTFCC if we have high confidence in the 7PET lineage assignment.
      if (has_complete_toxigenic) {
        # DEFINITIVE: clean VC1 cluster assignment - always include.
        if (isolate_data$category == "definitive") {
          gtfcc_meeting_samples <- c(gtfcc_meeting_samples, isolate_name)
        # PROBABLE: merged/novel cluster BUT strong supporting evidence - always include. 
        } else if (isolate_data$category == "probable") {
          gtfcc_meeting_samples <- c(gtfcc_meeting_samples, isolate_name)
        # POSSIBLE: borderline evidence - only include if high confidence.
        } else if (isolate_data$category == "possible") {
          # a "possible" isolate never meets the definition - three supporting markers promote a novel cluster to probable, and two
          # top out at a confidence score of 55 against the 60 needed for "High".
          non_gtfcc_samples <- c(non_gtfcc_samples, isolate_name)
        } else {
          # not definitive, probable, or possible - exclude from GTFCC count.
          non_gtfcc_samples <- c(non_gtfcc_samples, isolate_name)
        }
      } else {
        # incomplete toxigenic profile - exclude from GTFCC count.
        non_gtfcc_samples <- c(non_gtfcc_samples, isolate_name)
      }
    }
  }
} else {
  # fallback method when enhanced assessment isnt avail - this is a simpler approach that only looks at VC1 cluster + toxigenic profile:
  if (!is.null(df_typing_filtered) && !is.null(vir_filtered)) {
    # find the PopPUNK cluster column.
    poppunk_col <- NULL
    for (col in c("poppunk_cluster", "PopPUNK Cluster", "poppunk", "PopPUNK", "cluster")) {
      if (col %in% names(df_typing_filtered)) {
        poppunk_col <- col
        break
      }
    }
    typing_name_col <- find_name_column(df_typing_filtered)
    vir_name_col <- find_name_column(vir_filtered)
    if (!is.null(poppunk_col) && !is.null(typing_name_col)) {
      # identify samples w/ 7PET lineage markers - look for VC1 or cluster 1, including merged clusters containing 1.
      seven_pet_samples <- df_typing_filtered %>%
        filter(.data[[poppunk_col]] %in% c("1", "VC1") | 
               grepl("^1_|_1_|_1$", as.character(.data[[poppunk_col]]))) %>%
        pull(.data[[typing_name_col]])
      # find the cholera toxin gene columns.
      ctxA_col <- NULL
      ctxB_col <- NULL
      for (col in c("ctxA", "ctxa", "CTxA", "CTXA")) {
        if (col %in% names(vir_filtered)) { ctxA_col <- col; break }
      }
      for (col in c("ctxB", "ctxb", "CTxB", "CTXB")) {
        if (col %in% names(vir_filtered)) { ctxB_col <- col; break }
      }
      if (!is.null(ctxA_col) && !is.null(ctxB_col) && !is.null(vir_name_col)) {
        # identify samples w/ complete toxigenic profile (both ctxA & ctxB present).
        toxigenic_samples <- vir_filtered %>%
          filter(.data[[ctxA_col]] == "Present" & .data[[ctxB_col]] == "Present") %>%
          pull(.data[[vir_name_col]])
        # GTFCC-meeting samples = intersection of 7PET markers & complete toxigenic profile.
        gtfcc_meeting_samples <- intersect(seven_pet_samples, toxigenic_samples)
        non_gtfcc_samples <- setdiff(samples_passing_quality, gtfcc_meeting_samples)
      }
    }
  }
}


total_gtfcc_cases <- length(gtfcc_meeting_samples)
total_non_gtfcc_cases <- length(non_gtfcc_samples)
gtfcc_pct <- if(isolate_count > 0) format_pct_value((total_gtfcc_cases/isolate_count)*100) else 0
public_health_concern <- data_quality_acceptable && total_gtfcc_cases > 0


# 7PET SNP DISTANCE QUALITY CHECK:
snp_quality_warning <- FALSE
high_snp_pairs <- 0
total_7pet_pairs <- 0
total_7pet_for_snp <- 0
pct_high_snp <- 0


if (!is.null(snp_matrix) && !is.null(df_typing_filtered)) {
  tryCatch({
    # find the VC / PopPUNK column to identify 7PET isolates.
    vc_col_name <- NULL
    possible_vc_names <- c("vc", "VC", "Vc", "vC", "poppunk_cluster", "PopPUNK Cluster")
    for (col_name in possible_vc_names) {
      if (col_name %in% names(df_typing_filtered)) {
        vc_col_name <- col_name
        break
      }
    }
    if (!is.null(vc_col_name)) {
      # identify 7PET isolates - cluster "1", "VC1", or merged clusters starting with "1_".
      pet_isolates <- df_typing_filtered %>%
        filter(!is.na(.data[[vc_col_name]])) %>%
        filter(
          .data[[vc_col_name]] == "1" | 
          .data[[vc_col_name]] == "VC1" |
          grepl("^1_", as.character(.data[[vc_col_name]]))
        )
      total_7pet_for_snp <- nrow(pet_isolates)
      # we need at least 2 isolates for pairwise comparisons.
      if (total_7pet_for_snp > 1) {
        # get isolate names.
        name_col_snp <- find_name_column(pet_isolates)
        if (!is.null(name_col_snp) && is.data.frame(snp_matrix) && ncol(snp_matrix) > 1) {
          pet_names <- pet_isolates[[name_col_snp]]
          isolate_col <- names(snp_matrix)[1]
          # filter SNP matrix to 7PET isolates ONLY.
          pet_snp_matrix <- snp_matrix %>%
            filter(.data[[isolate_col]] %in% pet_names) %>%
            select(all_of(isolate_col), any_of(pet_names))
          if (nrow(pet_snp_matrix) > 1 && ncol(pet_snp_matrix) > 1) {
            snp_values_check <- as.matrix(pet_snp_matrix[, -1])
            high_snp_pairs <- sum(snp_values_check >= 104, na.rm = TRUE) / 2
            # calculate total possible pairwise comparisons.
            n_isolates <- nrow(pet_snp_matrix)
            total_7pet_pairs <- (n_isolates * (n_isolates - 1)) / 2
            if (total_7pet_pairs > 0 && high_snp_pairs > 0) {
              snp_quality_warning <- TRUE
              pct_high_snp <- format_pct_value((high_snp_pairs / total_7pet_pairs) * 100)
            }
          }
        }
      }
    }
    # if error:
  }, error = function(e) {
    message("Error in 7PET SNP distance check: ", e$message)
  })
}


# 7PET AND CHOLERA TOXIN COUNTS 
seven_pet_count <- 0
maybe_7pet_count <- 0


if (!is.null(df_typing_filtered)) {
  poppunk_col <- NULL
  for (col in c("poppunk_cluster", "PopPUNK Cluster", "poppunk", "PopPUNK", "cluster", "vc", "VC")) {
    if (col %in% names(df_typing_filtered)) {
      poppunk_col <- col
      break
    }
  }
  if (!is.null(poppunk_col)) {
    poppunk_values <- df_typing_filtered[[poppunk_col]]
    seven_pet_count <- sum(poppunk_values %in% c("1", "VC1"), na.rm = TRUE)
    merged_pattern <- grepl("^1_", as.character(poppunk_values))
    maybe_7pet_count <- sum(merged_pattern & !poppunk_values %in% c("1", "VC1"), na.rm = TRUE)
  }
}


total_7pet <- seven_pet_count + maybe_7pet_count
ctx_complete_count <- 0


if (!is.null(vir_filtered)) {
  ctxA_col <- NULL
  ctxB_col <- NULL
  for (col in c("ctxA", "ctxa", "CTxA", "CTXA")) {
    if (col %in% names(vir_filtered)) { ctxA_col <- col; break }
  }
  for (col in c("ctxB", "ctxb", "CTxB", "CTXB")) {
    if (col %in% names(vir_filtered)) { ctxB_col <- col; break }
  }
  if (!is.null(ctxA_col) && !is.null(ctxB_col)) {
    ctx_complete_count <- sum(
      vir_filtered[[ctxA_col]] == "Present" & vir_filtered[[ctxB_col]] == "Present",
      na.rm = TRUE
    )
  }
}


# AMR ANALYSIS - genotype (Pathogenwatch-predicted) resistance to the 3 GTFCC frontline antibiotics only (doxycycline, azithromycin, ciprofloxacin), including partial/intermediate calls. Falls back to all samples meeting quality thresholds if there are no GTFCC samples. resolve_amr_resistance function is the shared function the other three reports use also, so the figures here stay consistent with them.
df_metadata <- resolve_amr_resistance(df_metadata)

doxy_resistant <- 0
doxy_intermediate <- 0
azithro_resistant <- 0
azithro_intermediate <- 0
cipro_resistant <- 0
cipro_intermediate <- 0


# determine which samples to analyse for AMR - if we have GTFCC samples, use those; otherwise use all samples that meet quality thresholds.
amr_sample_set <- if (length(gtfcc_meeting_samples) > 0) {
  gtfcc_meeting_samples
} else {
  samples_passing_quality
}


amr_analysis_count <- length(amr_sample_set)


if (!is.null(amr) && length(amr_sample_set) > 0) {
  amr_clean <- amr %>% janitor::clean_names()
  amr_name_col <- find_name_column(amr_clean)
  if (!is.null(amr_name_col)) {
    amr_filtered <- amr_clean %>% filter(.data[[amr_name_col]] %in% amr_sample_set)
    amr_analysis_count <- nrow(amr_filtered)
    if (nrow(amr_filtered) > 0) {
      find_antibiotic_col <- function(df, patterns) {
        all_cols <- names(df)
        for (pattern in patterns) {
          exact_matches <- all_cols[tolower(all_cols) == tolower(pattern)]
          if (length(exact_matches) > 0) return(exact_matches[1])
          partial_matches <- grep(pattern, all_cols, ignore.case = TRUE, value = TRUE)
          if (length(partial_matches) > 0) return(partial_matches[1])
        }
        return(NULL)
      }
      doxy_col <- find_antibiotic_col(amr_filtered, c("doxycycline", "doxy", "dox"))
      azithro_col <- find_antibiotic_col(amr_filtered, c("azithromycin", "azithro", "azm", "azi"))
      cipro_col <- find_antibiotic_col(amr_filtered, c("ciprofloxacin", "cipro", "cip"))
      if (!is.null(doxy_col)) {
        doxy_resistant <- sum(toupper(amr_filtered[[doxy_col]]) == "RESISTANT", na.rm = TRUE)
        doxy_intermediate <- sum(toupper(amr_filtered[[doxy_col]]) == "INTERMEDIATE", na.rm = TRUE)
      }
      if (!is.null(azithro_col)) {
        azithro_resistant <- sum(toupper(amr_filtered[[azithro_col]]) == "RESISTANT", na.rm = TRUE)
        azithro_intermediate <- sum(toupper(amr_filtered[[azithro_col]]) == "INTERMEDIATE", na.rm = TRUE)
      }
      if (!is.null(cipro_col)) {
        cipro_resistant <- sum(toupper(amr_filtered[[cipro_col]]) == "RESISTANT", na.rm = TRUE)
        cipro_intermediate <- sum(toupper(amr_filtered[[cipro_col]]) == "INTERMEDIATE", na.rm = TRUE)
      }
    }
  }
}


doxy_resistant_pct <- if(amr_analysis_count > 0) format_pct_value((doxy_resistant/amr_analysis_count)*100) else 0
doxy_intermediate_pct <- if(amr_analysis_count > 0) format_pct_value((doxy_intermediate/amr_analysis_count)*100) else 0
azithro_resistant_pct <- if(amr_analysis_count > 0) format_pct_value((azithro_resistant/amr_analysis_count)*100) else 0
azithro_intermediate_pct <- if(amr_analysis_count > 0) format_pct_value((azithro_intermediate/amr_analysis_count)*100) else 0
cipro_resistant_pct <- if(amr_analysis_count > 0) format_pct_value((cipro_resistant/amr_analysis_count)*100) else 0
cipro_intermediate_pct <- if(amr_analysis_count > 0) format_pct_value((cipro_intermediate/amr_analysis_count)*100) else 0


# Frontline AMR Score values for the same sample set, so this reports headline AMR figures match the per-isolate scores in the Levels 1/2/3 reports.
frontline_resolved <- if (length(amr_sample_set) > 0) {
  resolve_frontline_scores(amr_sample_set, amr_data = amr, metadata = df_metadata)
} else {
  meta_scores <- df_metadata$AMR_RESISTANCE_SCORE
  list(scores = meta_scores, n_requested = length(meta_scores), n_scored = sum(!is.na(meta_scores)),
       n_unscored = sum(is.na(meta_scores)), unscored = character(0))
}
frontline_scores <- frontline_resolved$scores


# PLASMID ANALYSIS (if no GTFCC samples, analyse all samples meeting quality thresholds instead):
plasmids_detected <- FALSE
isolates_with_plasmids <- 0
plasmid_types <- character(0)


# use same sample set as AMR analysis:
plasmid_sample_set <- if (length(gtfcc_meeting_samples) > 0) {
  gtfcc_meeting_samples
} else {
  samples_passing_quality
}


if (!is.null(df_inctyper) && length(plasmid_sample_set) > 0) {
  tryCatch({
    inctyper_clean <- df_inctyper %>% janitor::clean_names()
    if ("inc_match" %in% names(inctyper_clean)) {
      inc_name_col <- find_name_column(inctyper_clean)
      if (!is.null(inc_name_col)) {
        inctyper_filtered <- inctyper_clean %>% 
          filter(.data[[inc_name_col]] %in% plasmid_sample_set)
        plasmid_data <- inctyper_filtered %>%
          filter(!is.na(inc_match) & inc_match != "" & inc_match != "No" & inc_match != "-")
        if (nrow(plasmid_data) > 0) {
          plasmids_detected <- TRUE
          isolates_with_plasmids <- length(unique(plasmid_data[[inc_name_col]]))
          plasmid_types <- unique(plasmid_data$inc_match)
        }
      }
    }
  }, error = function(e) {
    message("Error in plasmid analysis: ", e$message)
  })
}


# ISOLATE CATEGORIES 
potential_concern <- summarise_potential_isolates_of_concern(
  if (exists("enhanced_results")) enhanced_results else NULL,
  if (exists("vir_filtered")) vir_filtered else NULL
)
# the other two categories that the Level 2/3 reports flag.
isolates_of_interest <- summarise_isolates_of_interest(
  if (exists("enhanced_results")) enhanced_results else NULL,
  if (exists("df_typing_filtered")) df_typing_filtered else NULL
)
gtfcc_flagged_names <- if (exists("gtfcc_meeting_samples")) gtfcc_meeting_samples else character(0)
residual_isolates <- summarise_residual_isolates(
  if (exists("enhanced_results")) enhanced_results else NULL,
  c(gtfcc_flagged_names, potential_concern$isolates, isolates_of_interest$isolates)
)

# GENETIC DIVERSITY ANALYSIS (calculate for ALL samples meeting quality thresholds (not just GTFCC) - THEN calculate identical/closely-related counts for GTFCC samples separately):
genetic_diversity_level <- "unknown"
median_snps <- NA
q25_snps <- NA
q75_snps <- NA
total_snp_samples <- 0
median_snp_gtfcc <- NA
q25_gtfcc <- NA
q75_gtfcc <- NA
gtfcc_diversity_level <- "unknown"
identical_count <- 0
closely_related_count <- 0
gtfcc_snp_count <- 0


if (!is.null(snp_matrix) && length(samples_passing_quality) > 1) {
  tryCatch({
    # convert SNP matrix to a usable format:
    if (is.data.frame(snp_matrix) && ncol(snp_matrix) > 1) {
      snp_row_names <- snp_matrix[[1]]
      snp_values_matrix <- as.matrix(snp_matrix[, -1])
      rownames(snp_values_matrix) <- snp_row_names
      colnames(snp_values_matrix) <- snp_row_names
    } else {
      snp_values_matrix <- as.matrix(snp_matrix)
      snp_row_names <- rownames(snp_values_matrix)
    }
    # part 1: calculate overall diversity for ALL samples meeting quality thresholds.
    all_samples_in_matrix <- intersect(samples_passing_quality, snp_row_names)
    if (length(all_samples_in_matrix) > 1) {
      snp_matrix_all <- snp_values_matrix[all_samples_in_matrix, all_samples_in_matrix]
      snp_matrix_all <- apply(snp_matrix_all, 2, as.numeric)
      rownames(snp_matrix_all) <- all_samples_in_matrix
      colnames(snp_matrix_all) <- all_samples_in_matrix
      total_snp_samples <- nrow(snp_matrix_all)
      # get pairwise SNP values (upper triangle only to avoid double-counting!!).
      snp_values <- snp_matrix_all[upper.tri(snp_matrix_all)]
      snp_values <- snp_values[!is.na(snp_values)]
      if (length(snp_values) > 0) {
        median_snps <- median(snp_values, na.rm = TRUE)
        q25_snps <- quantile(snp_values, 0.25, na.rm = TRUE)
        q75_snps <- quantile(snp_values, 0.75, na.rm = TRUE)
        genetic_diversity_level <- if (median_snps <= 2) {
          "very low"
        } else if (median_snps <= 5) {
          "low"
        } else if (median_snps <= 20) {
          "moderate"
        } else if (median_snps <= 50) {
          "high"
        } else {
          "very high"
        }
      }
    }
    # Part 2: relatedness within the highest-priority group the dataset actually contains - GTFCC isolates where there are at least two,
    # otherwise the isolates of interest, so a dataset with no GTFCC isolates still gets a clonality answer.
    focus_samples <- if (length(gtfcc_meeting_samples) > 1) {
      gtfcc_meeting_samples
    } else if (!is.null(isolates_of_interest) && length(isolates_of_interest$isolates) > 1) {
      isolates_of_interest$isolates
    } else {
      character(0)
    }
    focus_label <- if (length(gtfcc_meeting_samples) > 1) {
      "meeting the GTFCC definition for cholera"
    } else {
      "of interest (toxigenic, not 7PET)"
    }
    if (length(focus_samples) > 1) {
      gtfcc_in_matrix <- intersect(focus_samples, snp_row_names)
      if (length(gtfcc_in_matrix) > 1) {
        snp_matrix_gtfcc <- snp_values_matrix[gtfcc_in_matrix, gtfcc_in_matrix]
        snp_matrix_gtfcc <- apply(snp_matrix_gtfcc, 2, as.numeric)
        rownames(snp_matrix_gtfcc) <- gtfcc_in_matrix
        colnames(snp_matrix_gtfcc) <- gtfcc_in_matrix
        gtfcc_snp_count <- nrow(snp_matrix_gtfcc)
        gtfcc_snp_values <- snp_matrix_gtfcc[upper.tri(snp_matrix_gtfcc)]
        gtfcc_snp_values <- gtfcc_snp_values[!is.na(gtfcc_snp_values)]
        if (length(gtfcc_snp_values) > 0) {
          median_snp_gtfcc <- median(gtfcc_snp_values, na.rm = TRUE)
          q25_gtfcc <- quantile(gtfcc_snp_values, 0.25, na.rm = TRUE)
          q75_gtfcc <- quantile(gtfcc_snp_values, 0.75, na.rm = TRUE)
          # determining diversity level for GTFCC samples.
          gtfcc_diversity_level <- case_when(
            median_snp_gtfcc <= 2 ~ "very low (median ≤ 2 SNPs)",
            median_snp_gtfcc <= 5 ~ "low (median ≤ 5 SNPs)",
            median_snp_gtfcc <= 20 ~ "moderate (median ≤ 20 SNPs)",
            median_snp_gtfcc <= 50 ~ "high (median ≤ 50 SNPs)",
            TRUE ~ "very high (median > 50 SNPs)"
          )
        } else {
          median_snp_gtfcc <- NA
          q25_gtfcc <- NA
          q75_gtfcc <- NA
          gtfcc_diversity_level <- "unknown"
        }
        # count isolates that are identical or closely-related to at least one other isolate.
        for (i in 1:nrow(snp_matrix_gtfcc)) {
          isolate_snps <- snp_matrix_gtfcc[i, ]
          isolate_snps <- isolate_snps[-i]  # NB!! remove self-comparison!!
          isolate_snps <- isolate_snps[!is.na(isolate_snps)]
          if (length(isolate_snps) > 0) {
            if (any(isolate_snps == 0, na.rm = TRUE)) {
              identical_count <- identical_count + 1
            } else if (any(isolate_snps >= 1 & isolate_snps <= 5, na.rm = TRUE)) {
              closely_related_count <- closely_related_count + 1
            }
          }
        }
      }
    }
  }, error = function(e) {
    message("SNP diversity analysis failed: ", e$message)
  })
}


if (total_snp_samples == 0) total_snp_samples <- isolate_count
if (gtfcc_snp_count == 0) gtfcc_snp_count <- total_gtfcc_cases


# DETECT IF WE NEED COMPACT MODE (lots of content that might overflow and wed prefer to keep all info on one page report (as much as possible anyways)):
# get length of additional observations text.
additional_obs_length <- nchar(trimws(params$additional_observations))
content_elements <- sum(c(
  !is.null(params$include_genomic_epi_background) && params$include_genomic_epi_background,
  snp_quality_warning,  # sequencing quality concern bullet.
  n_failing_samples > 0,  # longer data quality text when samples excluded.
  plasmids_detected && isolates_with_plasmids > 0,  # extra sentence on the end of the AMR bullet.
  additional_obs_length > 100  # moderately long additional observations - set to 100 but can be changed if needed.
))


# basically use compact mode if:
# 1. we have 3+ extra content elements, OR 2. additional observations text is quite long by itself (>100 characters)
use_compact_mode <- (content_elements >= 3) || (additional_obs_length > 100)
```

```{r title-page-layout, echo=FALSE, results='asis'}
# TITLE PAGE FORMATTING:
# is a header image being shown? Needed twice - once to place it, and once to stop the title block running underneath it.
has_header_image <- (!is.null(params$custom_header_image) &&
                     params$custom_header_image != "" &&
                     nchar(trimws(params$custom_header_image)) > 0 &&
                     file.exists(params$custom_header_image)) ||
                    (!is.null(params$custom_header_image_name) &&
                     nchar(trimws(params$custom_header_image_name)) > 0)
if (!is.null(params$custom_header_image) && 
    params$custom_header_image != "" && 
    nchar(trimws(params$custom_header_image)) > 0 &&
    file.exists(params$custom_header_image)) {
  image_path <- gsub("\\\\", "/", params$custom_header_image)
  cat("\\begin{textblock*}{6cm}(12cm,-0.6cm)\n")  # unchanged by the margin widening - textpos measures from the page edge, so this keeps the logo where it has always sat 
  cat("\\raggedleft\n")
  cat("\\includegraphics[width=5.5cm,height=4cm,keepaspectratio]{", image_path, "}\n")
  cat("\\end{textblock*}\n\n")
} else if (!is.null(params$custom_header_image_name) && 
           nchar(trimws(params$custom_header_image_name)) > 0) {
  cat("\\begin{textblock*}{6cm}(10.5cm,-0.6cm)\n")  # unchanged by the margin widening - textpos measures from the page edge, so this keeps the logo where it has always sat
  cat("\\raggedleft\n")
  cat("\\includegraphics[width=5.5cm,height=4cm,keepaspectratio]{", params$custom_header_image_name, "}\n")
  cat("\\end{textblock*}\n\n")
}


cat("\\vspace{-0.6cm}\n") 
cat("\\noindent\n")
cat("\\begin{minipage}[t]{",
    if (has_header_image) "\\dimexpr 11cm-1.5cm-0.4cm\\relax" else "0.65\\textwidth",
    "}\n", sep = "")
cat("\\raggedright\n")
cat("{\\LARGE\\bfseries ", params$report_title, "}\\par\n")
cat("\\vspace{0.3cm}\n")
cat("{\\large\\textbf{", params$organisation_name, "}}\\par\n")
cat("\\vspace{0.1cm}\n")
cat("{\\large\\textbf{", params$country_name, "}}\\par\n")
cat("\\vspace{0.3cm}\n")
cat("{\\normalsize ", format(as.Date(params$report_date), '%B %d, %Y'), "}\\par\n")
cat("\\vspace{0.2cm}\n")
cat("\\textit{\\small Isolate Collection Period: ", date_range, "}\\par\n")
cat("\\textit{\\small Analysis carried out by: ", params$advisor_name, "}\\par\n")
cat("\\end{minipage}\n\n")
cat("\\vspace{0.5cm}\n\n")


if (use_compact_mode) {
  cat("\\small\n")
}
```

\section{EXECUTIVE SUMMARY}

```{r alert-banner, results='asis'}
# GTFCC ALERT BANNER. One box, coloured and headed by the highest priority category present, with every other category on a single "Also detected" line inside it - see executive_assessment_banner_latex function in utils.R.
cat(executive_assessment_banner_latex(
  n_gtfcc                 = total_gtfcc_cases,
  potential_concern       = potential_concern,
  isolates_of_interest    = isolates_of_interest,
  n_residual              = residual_isolates$n,
  isolate_count           = isolate_count,
  data_quality_acceptable = data_quality_acceptable,
  quality_data_available  = quality_data_available,
  assembly_quality_score  = assembly_quality_score,
  missing_inputs          = gtfcc_missing_inputs
))
```

\vspace{0.3cm}

```{r executive-bullets, results='asis'}
# EXECUTIVE REPOT BULLETPOINTS FORMATTING:
# list spacing is already minimal - header.tex applies \setlist{nosep} globally.
cat("\\begin{itemize}[itemsep=2pt,parsep=0pt,topsep=3pt,partopsep=0pt]\n")


# BULLET 1: genomic epidemiology context (optional checkbox in-app).
if (!is.null(params$include_genomic_epi_background) && params$include_genomic_epi_background) {
  cat("\\item Genomic epidemiology is a powerful tool for tracking the importation and transmission of cholera, identifying outbreak sources, monitoring antimicrobial resistance patterns, and assessing the effectiveness of public health interventions.\n\n")
}


# BULLET 2: what/who/where/when?
cat("\\item A total of \\textbf{", total_samples_submitted, " \\textit{Vibrio cholerae} ",
    pluralise(total_samples_submitted, "isolate"), "}, the bacterium responsible for cholera disease, ",
    if(total_samples_submitted == 1) "was" else "were", " isolated and sequenced from ", sep="")
if (!is.na(unique_locations)) {
  cat("\\textbf{", unique_locations, " unique ", pluralise(unique_locations, "location"), "}", sep="")
} else {
  cat("multiple locations")
}
# only add "across X" if we have the country information - otherwise it duplicates the location count.
if (!is.null(countries_list)) {
  cat(" across \\textbf{", countries_list, "}", sep="")
}
cat(" from \\textbf{", date_range, "}.\n\n", sep="")


# BULLET 3: data quality assessment.
cat("\\item \\textbf{Data Quality Assessment:} ")
if (n_failing_samples == 0) {
  cat("All ", total_samples_submitted, " ", pluralise(total_samples_submitted, "isolate"), 
      " met established genomic data quality thresholds (overall quality score: ", 
      round(assembly_quality_score, 2), "/3.0). ", 
      "The genomic findings presented below are based on analysis of all ", 
      pluralise(total_samples_submitted, "isolate"), ".\n\n", sep="")
} else {
  cat(n_failing_samples, " of ", total_samples_submitted, " ", 
      pluralise(total_samples_submitted, "isolate"), 
      " did not meet established genomic data quality thresholds and ", 
      if(n_failing_samples == 1) "has" else "have", 
      " been excluded from subsequent genomic analysis. ", sep="")
  
  cat("The genomic findings presented below are based on analysis of the remaining \\textbf{", 
      isolate_count, " ", pluralise(isolate_count, "isolate"), " meeting quality thresholds",
      "} (overall quality score: ", round(assembly_quality_score, 2), "/3.0).\n\n", sep="")
}


# CONDITIONAL BULLET: 7PET SNP Distance Warning (only appears if high distances are detected).
if (snp_quality_warning && total_7pet_for_snp > 1) {
  cat("\\item \\textbf{Sequencing Quality Concern:} ")
  cat("The genetic data shows large differences between isolates that are expected to be similar. ")
  cat("Pandemic cholera isolates (7PET lineage) are typically closely related to each other, commonly differing by 0-20 SNPs, but ", 
      pct_high_snp, "\\% of comparisons between suspected pandemic cholera isolates in this dataset show greater variation than expected ($\\geq$ 104 SNPs). ", sep="")
  cat("This may reflect presence of historical 7PET isolates or potential errors introduced during sequencing processes rather than true biological differences. ")
  cat("The genetic relationship findings in this report should be interpreted with caution.\n\n")
}


# BULLET 4: GTFCC definition.
cat("\\item \\textbf{GTFCC Definition:} According to the Global Task Force on Cholera Control (GTFCC), cholera is defined as `a disease caused by toxigenic \\textit{Vibrio cholerae} O1 or O139, carrying the \\textit{ctxAB} genes encoding the cholera toxin, linked to the seventh pandemic lineage [7PET]' (GTFCC (2024), Guidance Document: Public Health Surveillance for Cholera \\& GTFCC (2022), Cholera-Free Status Documentation, Recognition, Maintenance By The GTFCC). ")
if (!gtfcc_assessable) {
  # no lineage or toxin data - say the assessment wasnt possible, rather than "none meet this definition".
  cat("Whether the ", isolate_count, " ", pluralise(isolate_count, "isolate"),
      " meeting quality thresholds ", if (isolate_count == 1) "meets" else "meet",
      " this definition \\textbf{could not be assessed}, as the ", paste(gtfcc_missing_inputs, collapse = " and "),
      if (length(gtfcc_missing_inputs) == 1) " file was" else " files were", " not supplied.\n\n", sep="")
} else if (total_gtfcc_cases > 0) {
  cat("Of the ", isolate_count, " ", pluralise(isolate_count, "isolate"), " meeting quality thresholds, ", sep="")
  cat("\\textbf{", total_gtfcc_cases, " (", gtfcc_pct, "\\%) ",
      if(total_gtfcc_cases == 1) "meets" else "meet",
      " this definition}", sep="")
  n_outside <- potential_concern$n + isolates_of_interest$n + residual_isolates$n
  if (isTRUE(quality_data_available) && isTRUE(data_quality_acceptable) &&
      n_outside > 0 && n_outside == isolate_count - total_gtfcc_cases) {
    cat(if (n_outside == 1) ". The remaining isolate falls"
        else paste0(". The remaining ", n_outside, " isolates fall"),
        " outside it for the reasons summarised above", sep="")
  }
  cat(" \\textit{(See level 3 and level 2 reports for GTFCC inclusion/exclusion criteria).}\n\n", sep="")
} else {
  cat("Of the ", isolate_count, " ", pluralise(isolate_count, "isolate"), " meeting quality thresholds, ", sep="")
  cat("\\textbf{none ", if(isolate_count == 1) "meets" else "meet", " this definition} \\textit{(See level 3 and level 2 reports for GTFCC inclusion/exclusion criteria).}\n\n", sep="")
}


# BULLET 5: AMR / Frontline AMR Score. States the genotype-only framing once in the header, then the results - the scoring rule itself is already covered in full in the Level 1/2/3 reports.
cat("\\item \\textbf{Antimicrobial Resistance (Frontline AMR Score (predicted phenotype from genotype)):} ", sep="")
# adjust intro text based on whether were reporting GTFCC samples or ALL samples.
if (!gtfcc_assessable) {
  cat("As GTFCC status could not be assessed, predicted resistance to the 3 GTFCC frontline antibiotics is reported for all ",
      amr_analysis_count, " ", pluralise(amr_analysis_count, "isolate"), " meeting quality thresholds: ", sep="")
} else if (total_gtfcc_cases == 0) {
  cat("As no isolates met the GTFCC definition for cholera, predicted resistance to the 3 GTFCC frontline antibiotics is reported for all ",
      amr_analysis_count, " ", pluralise(amr_analysis_count, "isolate"), " meeting quality thresholds: ", sep="")
} else {
  cat("Of the ", total_gtfcc_cases, " ", pluralise(total_gtfcc_cases, "isolate"),
      " meeting the GTFCC definition for cholera, predicted resistance to the 3 GTFCC frontline antibiotics was as follows: ", sep="")
}
build_amr_text <- function(resistant_count, resistant_pct, intermediate_count, intermediate_pct,
                           antibiotic, total) {
  parts <- c()
  if (resistant_count > 0) {
    parts <- c(parts, paste0(resistant_count, " (", resistant_pct, "\\%) ",
                             if(resistant_count == 1) "has" else "have",
                             " predicted resistance to ", antibiotic))
  }
  if (intermediate_count > 0) {
    parts <- c(parts, paste0(intermediate_count, " (", intermediate_pct, "\\%) ",
                             if(intermediate_count == 1) "has" else "have",
                             " predicted partial resistance to ", antibiotic))
  }
  if (resistant_count == 0 && intermediate_count == 0) {
    return(paste0("none ", if(total == 1) "has" else "have", " predicted resistance to ", antibiotic))
  }
  return(paste(parts, collapse = " and "))
}


doxy_text <- build_amr_text(doxy_resistant, doxy_resistant_pct, doxy_intermediate, doxy_intermediate_pct,
                            "doxycycline", amr_analysis_count)
azithro_text <- build_amr_text(azithro_resistant, azithro_resistant_pct, azithro_intermediate, azithro_intermediate_pct,
                               "azithromycin", amr_analysis_count)
cipro_text <- build_amr_text(cipro_resistant, cipro_resistant_pct, cipro_intermediate, cipro_intermediate_pct,
                             "ciprofloxacin", amr_analysis_count)
cat(paste(c(doxy_text, azithro_text, cipro_text), collapse = "; "), ".", sep="")
# FRONTLINE AMR SCORE - headline only. The full per-score distribution is Level 1/2 detail; a decision maker may need how many isolates
# resist how many of the frontline drugs.
if (length(frontline_scores) > 0) {
  scored <- frontline_scores[!is.na(frontline_scores)]
  no_data_count <- sum(is.na(frontline_scores))
  if (length(scored) > 0) {
    any_resistance <- sum(scored > 0)
    all_three      <- sum(scored == 3)
    cat(" Overall, ", any_resistance, " of ", length(scored), " ",
        pluralise(length(scored), "isolate"), " (",
        .format_pct(any_resistance, length(scored)), "\\%) ",
        if (any_resistance == 1) "carries" else "carry",
        " predicted resistance to at least one frontline antibiotic", sep = "")
    if (all_three > 0) {
      cat(", including ", all_three, " with predicted resistance to all three", sep = "")
    }
    cat(" \\textit{(Frontline AMR Score 0-3; full breakdown in the Level 1-3 reports)}.", sep = "")
  }
  if (no_data_count > 0) {
    cat(" ", no_data_count, " ", pluralise(no_data_count, "isolate"),
        " had no AMR data available.", sep = "")
  }
}
# plasmid info - also adjusted for the sample set being used:
if (plasmids_detected && isolates_with_plasmids > 0) {
  cat(" In addition, potential resistance-transmitting plasmids were detected in ",
      isolates_with_plasmids, " ", pluralise(isolates_with_plasmids, "isolate"), ".", sep="")
}
cat("\n\n")


# BULLET 6: genetic diversity.
cat("\\item \\textbf{Genetic Relationships:} ")
if (!is.na(median_snps) && total_snp_samples > 1) {
  # firstly - report overall diversity for ALL samples meeting quality thresholds.
  cat("Overall genetic diversity between all ", total_snp_samples, " ", 
      pluralise(total_snp_samples, "isolate"), " meeting quality thresholds is ", 
      genetic_diversity_level, " (median ", format_snp_count(median_snps), " ", 
      pluralise(round_snp_count(median_snps), "SNP"), " between isolate pairs (SNPs = single-letter DNA changes)", sep="")
  if (!is.na(q25_snps) && !is.na(q75_snps)) {
    cat("; ", format_snp_count(q25_snps), "-", format_snp_count(q75_snps), " SNPs (IQR)", sep="")
  }
  cat("). ")
  # secondly - report GTFCC-specific relationships w/ detail.
  if (length(focus_samples) > 1 && (identical_count > 0 || closely_related_count > 0)) {
    cat("Of the ", gtfcc_snp_count, " ", pluralise(gtfcc_snp_count, "isolate"),
        " ", focus_label, ", ", sep="")
    relationship_parts <- c()
    if (identical_count > 0) {
      relationship_parts <- c(relationship_parts, 
        paste0(identical_count, " ", pluralise(identical_count, "isolate"), " ", 
               if(identical_count == 1) "is" else "are", 
               " genetically identical (0 SNPs) to at least one other isolate"))
    }
    if (closely_related_count > 0) {
      relationship_parts <- c(relationship_parts, 
        paste0(closely_related_count, " ", pluralise(closely_related_count, "isolate"), " ", 
               if(closely_related_count == 1) "differs" else "differ",
               " by 1-5 SNPs from at least one other isolate (but ", 
               if(closely_related_count == 1) "is" else "are", 
               " not genetically identical to any isolate)"))
    }
    cat(paste(relationship_parts, collapse = "; "), ". ", sep="")
  } else if (total_gtfcc_cases == 1) {
    cat("Only one isolate meets the GTFCC definition for cholera, so pairwise comparisons between GTFCC isolates are not possible. ")
  }
  # thirdly - interpretations at the END (covering both overall diversity AND the close relationships).
  if (genetic_diversity_level %in% c("very low", "low")) {
    cat("Low genetic diversity may reflect recent transmission and/or a common-source outbreak. ")
  } else if (genetic_diversity_level == "moderate") {
    cat("Moderate genetic diversity may reflect multiple introductions and/or local evolution over time. ")
  } else {
    cat("High genetic diversity may reflect multiple introductions, local evolution over time, non-7PET isolates in the set, or sequencing artefacts. ")
  }
  # close-relationship interpretation is folded into the diversity interpretation above rather than given its own sentence.
  if (length(focus_samples) > 1 && (identical_count > 0 || closely_related_count > 0)) {
    cat("Identical or near-identical isolates can indicate recent transmission and/or a common source.")
  }
} else if (total_snp_samples == 1) {
  cat("Only one isolate meets quality thresholds; genetic diversity assessment requires multiple isolates.")
} else {
  cat("Genetic diversity analysis was not available for this dataset.")
}
cat("\n\n")


# BULLET 7: additional observations (user-provided in-app).
if (!is.null(params$additional_observations) && nchar(trimws(params$additional_observations)) > 0) {
  obs_text <- params$additional_observations
  obs_text <- gsub("&", "\\\\&", obs_text)
  obs_text <- gsub("%", "\\\\%", obs_text)
  obs_text <- gsub("\\$", "\\\\$", obs_text)
  obs_text <- gsub("#", "\\\\#", obs_text)
  obs_text <- gsub("_", "\\\\_", obs_text)
  cat("\\item \\textbf{Additional Observations:} ", obs_text, "\n\n", sep="")
}


cat("\\end{itemize}\n")
```

```{r reset-font, results='asis', echo=FALSE}
# COMPACT MODE:
if (use_compact_mode) {
  cat("\\normalsize\n")
}
```

\vfill

\begin{center}
\scriptsize
\textit{Generated using VibReport from analyses carried out on the Pathogenwatch platform (last tested on v96). VibReport is a research tool only - not a diagnostic tool.}

\end{center}
````
