## Supplementary material for "Automated genomic surveillance report cards to enable pathogen control and elimination exemplified by cholera": File S1: header.tex

%%%%%%%%%%%%%%%%%%%%%%%%%%%%%%%%%%%%%%%%%%%%%%%
%%% header.tex - LaTeX header for VibReport %%%
%%%%%%%%%%%%%%%%%%%%%%%%%%%%%%%%%%%%%%%%%%%%%%%


% configuration package.
\PassOptionsToPackage{bottom=2.0cm,top=1.5cm,left=2.0cm,right=2.0cm}{geometry}
\AtBeginDocument{\RequirePackage{geometry}}
\raggedbottom 


% add required packages.
\usepackage{textpos}  
\usepackage{subcaption}
\usepackage[export]{adjustbox}
\usepackage{wrapfig}
\usepackage[dvipsnames]{xcolor}
\usepackage{tcolorbox}
\usepackage{emoji}
\usepackage{enumitem}
\usepackage{fancyhdr}
\usepackage{graphicx}
\usepackage{hyperref}
\usepackage{titlesec}
\usepackage{float}


% image handling for custom header images.
\graphicspath{{./}{./Images/}}


% making sure the H float specifier works properly.
\restylefloat{figure}


% seting default image scaling behaviour.
\makeatletter
\def\maxwidth{\ifdim\Gin@nat@width>\linewidth\linewidth\else\Gin@nat@width\fi}
\def\maxheight{\ifdim\Gin@nat@height>\textheight\textheight\else\Gin@nat@height\fi}
\makeatother
\setkeys{Gin}{width=\maxwidth,height=\maxheight,keepaspectratio}


% Vibrio cholerae colours.
\definecolor{cholerablue}{HTML}{036A99}
\definecolor{cholerapurple}{HTML}{71319D}


% customised title formatting.
\titleformat{\section}
{\color{cholerablue}\normalfont\Large\bfseries}
{\color{cholerablue}\thesection.}{1em}{}
\titlespacing*{\section}
{0pt}{2.5ex}{2.0ex}


\titleformat{\subsection}
{\color{cholerablue}\normalfont\large\bfseries}
{\color{cholerablue}\thesubsection.}{1em}{}
\titlespacing*{\subsection}
{0pt}{2.5ex}{2.0ex}


% custom itemize environment.
\setlist[itemize,1]{label=$\bullet$}
\setlist[itemize,2]{label=$\circ$}
\setlist[itemize,3]{label=$-$}
\setlist{nosep}


% custom headers & footers.
\pagestyle{fancy}
\fancyhf{}
\fancyhead[L]{\small VibReport}
\fancyhead[R]{\small Genomic Report Card}
\fancyfoot[C]{\thepage}
\renewcommand{\headrulewidth}{0.3pt}
\renewcommand{\footrulewidth}{0.3pt}
\setlength{\headheight}{11pt}


% configure hyperlinks.
\hypersetup{
  colorlinks=true,
  linkcolor=blue,
  filecolor=magenta,
  urlcolor=blue,
}


% set indentations.
\setlength\parindent{0pt}
\setlength{\parskip}{0.5ex}


% completely disable automatic title generation.
\makeatletter
\renewcommand{\maketitle}{}  
\makeatother


% text positioning for logo.
\setlength{\TPHorizModule}{1cm}
\setlength{\TPVertModule}{1cm}


% END OF HEADER.TEX %


%%%%%%%%%%%%%%%%%%%%%%%%%%%%%%%%%%%%%%%%%%%
