## Supplementary material for "Automated genomic surveillance report cards to enable pathogen control and elimination exemplified by cholera": File S1: level_1_report.Rmd

````
---
title: "`r params$report_title`"
date: "`r params$report_date`"
output:
  html_document:
    toc: true
    toc_depth: 2
    toc_float: FALSE
    number_sections: true
    df_print: paged
    theme: flatly
    highlight: tango
    css: "style.css"
    self_contained: true
params:
  report_title: "Level 1 Report - Cholera Genomic Analysis"
  report_date: !r Sys.Date()
  metadata: NULL
  tree_data: NULL
  tree_metadata: NULL
  sample_data:
    value:
      typing: NULL
      amr: NULL
      vir: NULL
      snp_matrix: NULL
      df_stats: NULL
      df_mlst: NULL
      score_matrix: NULL
      amr_genes: NULL
      snp_data: NULL
      df_inctyper: NULL
---

```{=html}
<style>
h1 {
  color: #71319D;  
}
h2 {
  color: #036A99;  
}
h3 {
  color: #16a085; 
}
.toc-content {
  padding-top: 20px;
}
.main-container {
  max-width: 1200px;
  margin-left: auto;
  margin-right: auto;
}
.panel-heading {
  cursor: pointer;
}
.summary-box {
  border-left: 4px solid #18BC9C;
  padding: 10px 20px;
  background-color: #f8f9fa;
  margin-bottom: 20px;
  border-radius: 0 5px 5px 0;
}
.references-section {
  border-left: 4px solid #2C3E50;
  padding: 15px 20px;
  background-color: #f8f9fa;
  margin: 20px 0;
  border-radius: 0 5px 5px 0;
}
.references-section h3 {
  color: #2C3E50;
  margin-top: 0;
  font-weight: bold;
}
.methodology-note {
  border-left: 4px solid #8E44AD;
  padding: 15px 20px;
  background-color: #f4f3f8;
  margin: 20px 0;
  border-radius: 0 5px 5px 0;
}
.methodology-note h4 {
  color: #8E44AD;
  margin-top: 0;
  font-weight: bold;
}
.report-credits {
  border-left: 4px solid #16A085;
  padding: 15px 20px;
  background-color: #f0fffe;
  margin: 20px 0;
  border-radius: 0 5px 5px 0;
}
.report-credits h4 {
  color: #16A085;
  margin-top: 0;
  font-weight: bold;
}
</style>
```

::: {style="display: flex; justify-content: space-between; align-items: center; width: 100%; margin-top: 30px;"}
<img src="www/vibriowatch_logo.png" style="width:350px; float: right; margin-left: 20px;" onerror="this.style.display=&apos;none&apos;"/>
:::


```{r setup, include=FALSE}
#################################
### LEVEL 1 REPORT TEMPLATE   ###
#################################
#
# load packages:
knitr::opts_chunk$set(echo = FALSE, warning = FALSE, message = FALSE)
library(DT)
library(readr)  
library(heatmaply)
library(tidyverse)
library(pheatmap)
library(knitr)
library(plotly)
library(leaflet)
library(dplyr)
library(janitor)
library(ggtree)
library(treeio)
library(ggplot2)
library(ggiraph)
library(geosphere)
library(RColorBrewer)
library(glue)
library(purrr)
library(htmltools)
library(ggnewscale)
library(ggtreeExtra)
library(tibble)
library(stringr)
library(ggforce)


# source utils.R: knitr sets the working directory to this templates own directory, but utils.R lives one level up at the app root,
# so resolve the path properly & warn loudly if it genuinely cant be found.
utils_path <- Find(file.exists, c("utils.R",
                                  file.path("..", "utils.R"),
                                  file.path(dirname(getwd()), "utils.R")))
if (!is.null(utils_path)) {
  source(utils_path)
} else {
  warning("utils.R could not be located from ", getwd(),
          " - falling back to whatever definitions are already loaded in this R session.")
}


# this report is self-contained, so every charts JS/CSS/fonts get base64'd into the single .html that the user downloads. Shrinking plotly.js from its full size bundle to the smaller cartesian one - these reports only draw scatter/bar/heatmap traces. Applies to every plotly chart below, including the ones heatmaply() produces. See utils.R...
if (exists("enable_compact_plotly_bundle")) enable_compact_plotly_bundle()


# fallback definitions in case utils.R didnt load properly.
if (!exists("get_dataset_date_precision")) {
  get_dataset_date_precision <- function(df) {
    if (!"date_precision" %in% names(df)) {
      return("day")
    }
    precisions <- df$date_precision[!is.na(df$date_precision)]
    if (length(precisions) == 0) return("day")
    if ("year" %in% precisions) return("year")
    if ("month" %in% precisions) return("month")
    return("day")
  }
}


if (!exists("detect_date_precision")) {
  detect_date_precision <- function(date_value) {
    value <- as.character(date_value)
    if (is.na(value) || trimws(value) == "") return(NA_character_)
    clean_value <- trimws(value)
    clean_value <- gsub("\\b(\\d{1,2})(st|nd|rd|th)\\b", "\\1", clean_value, ignore.case = TRUE)
    if (grepl("^\\d{4}$", clean_value)) return("year")
    month_year_patterns <- c("^[A-Za-z]+ \\d{4}$", "^\\d{1,2}/\\d{4}$", "^\\d{1,2}-\\d{4}$", "^\\d{4}-\\d{1,2}$", "^\\d{4}/\\d{1,2}$")
    for (pattern in month_year_patterns) {
      if (grepl(pattern, clean_value, ignore.case = TRUE)) return("month")
    }
    full_date_patterns <- c("\\d{1,2}[/-]\\d{1,2}[/-]\\d{2,4}", "\\d{1,2} [A-Za-z]+ \\d{4}", "[A-Za-z]+ \\d{1,2},? \\d{4}", "\\d{4}[/-]\\d{1,2}[/-]\\d{1,2}")
    for (pattern in full_date_patterns) {
      if (grepl(pattern, clean_value, ignore.case = TRUE)) return("day")
    }
    if (grepl("\\b(19|20)\\d{2}\\b", clean_value)) return("year")
    return(NA_character_)
  }
}

# fallback for add_parsed_dates.
if (!exists("add_parsed_dates") || !("date_precision" %in% names(formals(add_parsed_dates)))) {
  add_parsed_dates <- function(df, date_col_name = NULL) {
    # find date column.
    if (is.null(date_col_name)) {
      possible_names <- c("date", "DATE", "Date", "DATE.1", "date.1", 
                          "collection_date", "COLLECTION_DATE", "year", "YEAR")
      for (name in possible_names) {
        if (name %in% names(df)) {
          date_col_name <- name
          break
        }
      }
    }
    if (is.null(date_col_name) || !date_col_name %in% names(df)) {
      df$parsed_date <- as.Date(NA)
      df$date_precision <- NA_character_
      return(df)
    }
    # parse dates using existing function / inline.
    if (exists("parse_date_for_display")) {
      df$parsed_date <- parse_date_for_display(df[[date_col_name]])
    } else {
      # inline simple date parsing.
      df$parsed_date <- as.Date(rep(NA, nrow(df)))
      for (i in seq_len(nrow(df))) {
        val <- as.character(df[[date_col_name]][i])
        if (!is.na(val) && trimws(val) != "") {
          # try year ONLY.
          if (grepl("^\\d{4}$", trimws(val))) {
            df$parsed_date[i] <- as.Date(paste0(trimws(val), "-07-01"))
          } else {
            # try standard formats.
            for (fmt in c("%d %B %Y", "%d %b %Y", "%d/%m/%Y", "%Y-%m-%d")) {
              test <- tryCatch(as.Date(val, format = fmt), error = function(e) NA)
              if (!is.na(test)) { df$parsed_date[i] <- test; break }
            }
          }
        }
      }
    }
    # detect precision for each date.
    df$date_precision <- sapply(df[[date_col_name]], detect_date_precision)
    return(df)
  }
}
```

```{r girafe-font-aliases, results='asis'}
# zero-byte @font-face rules aliasing the Liberation font names used by the ggiraph figures onto fonts the reader already has.
# Paired with girafe_font_set() at the girafe() call. 
if (exists("girafe_font_face_css")) cat(girafe_font_face_css())
```

------------------------------------------------------------------------

# Executive Summary

```{r quick-summary, results='asis'}
# load metadata and prepare it for use in the report: the prepare_metadata_for_report function adds lowercase column aliases so that we can refer to
# columns like "isolation" and "latitude" without calling clean_names function.
df_metadata <- params$metadata %>%
  prepare_metadata_for_report() %>%
  add_parsed_dates()


isolate_count <- nrow(df_metadata)


date_range <- create_date_range_summary(df_metadata)


# create location text.
if (all(c("latitude", "longitude") %in% names(df_metadata))) {
  # get unique coordinate pairs
  unique_coords <- df_metadata %>%
    filter(!is.na(latitude) & !is.na(longitude)) %>%
    distinct(latitude, longitude)
  n_unique_locations <- nrow(unique_coords)
  # try determine country from isolation column.
  if ("isolation" %in% names(df_metadata)) {
    # extract unique locations.
    locations <- unique(df_metadata$isolation[!is.na(df_metadata$isolation)])
    # simple country detection - looks for common patterns - this assumes format like "City, Country" or just "Country".
    countries <- unique(sapply(locations, function(loc) {
      parts <- strsplit(loc, ",")[[1]]
      trimws(parts[length(parts)])  
    }))
    if (length(countries) == 1) {
      location_text <- paste0(isolate_count, " isolates isolated from ", 
                             n_unique_locations, " unique location", 
                             ifelse(n_unique_locations > 1, "s", ""), 
                             " from ", date_range, 
                             ". See the map below for the geographic distribution")
    } else if (length(countries) <= 3) {
      country_list <- paste(countries, collapse = ", ")
      location_text <- paste0(isolate_count, " isolates isolated from ", 
                             n_unique_locations, " unique locations ", 
                             " from ", date_range,
                             ". See the map below for the geographic distribution")
    } else {
      location_text <- paste0(isolate_count, " isolates isolated from ", 
                             n_unique_locations, " unique locations ", 
                             " from ", date_range,
                             ". See the map below for the geographic distribution")
    }
  } else {
    location_text <- paste0(isolate_count, " isolates isolated from ", 
                           n_unique_locations, " unique location", 
                           ifelse(n_unique_locations > 1, "s", ""),
                           " from ", date_range,
                           ". See the map below for the geographic distribution")
  }
} else {
  # no coordinates avail - fallback to previous approach.
  if ("isolation" %in% names(df_metadata)) {
    regions <- unique(df_metadata$isolation[!is.na(df_metadata$isolation)])
    n_regions <- length(regions)
    location_text <- paste0(isolate_count, " isolates were collected from ", 
                           n_regions, " location", 
                           ifelse(n_regions > 1, "s", ""),
                           " from ", date_range,
                           " (geographic coordinates not available for mapping)")
  } else {
    location_text <- paste0(isolate_count, " isolates were analysed from ", date_range)
  }
}


cat('<div class="summary-box">')
cat(paste0('<p>This report provides a detailed genomic investigation of <b>', location_text, '</b>.', missing_metadata_sentence(df_metadata), '</p>'))
cat('<p>The goal of this report is to accurately and effectively summarise all data generated from Pathogenwatch analyses, and to critically inform public health scientists, bioinformaticians, and laboratory technicians about the current genomic trends in cholera outbreaks - including lineage information, transmission, AMR and virulence characteristics. **According to the Global Task Force on Cholera Control (GTFCC), cholera is defined as a disease caused by toxigenic *Vibrio cholerae* O1 or O139, carrying the ctxAB genes encoding the cholera toxin (CT), linked to the seventh pandemic lineage or any lineage that might emerge with similar properties** [1].</p>')
cat('<p>Pathogenwatch (last tested on v96) is a genomic surveillance platform that enables rapid analysis and visualisation of bacterial pathogen genomes. It helps public health labs, researchers, and epidemiologists monitor disease outbreaks by providing tools for identifying lineages, tracking antimicrobial resistance (AMR), and comparing isolates with global datasets and closest relatives. Many of the descriptions provided within this report derive from the Pathogenwatch website. Find out more here - <a href="https://cgps.gitbook.io/pathogenwatch" target="_blank">Pathogenwatch</a></p>')
cat('<p>Vibriowatch is a project supporting the genomic surveillance of *Vibrio cholerae*. It has produced a curated dataset of 6,014 *V. cholerae* genomes and their associated metadata, collected between 1916 and 2023, which is available within Pathogenwatch to place newly analysed isolates in their genomic context. For detailed instructions on how to analyse your *V. cholerae* genomic data on Pathogenwatch, please visit <a href="https://vibriowatch.readthedocs.io/en/latest/vibriogenomes.html#" target="_blank">Vibriowatch</a>. Additionally, if you would like to learn more about cholera genomics, please visit <a href="https://cholerabook.readthedocs.io/en/latest/" target="_blank">CholeraBook</a>.</p>')
cat('</div>')
```

------------------------------------------------------------------------

```{r tabular-summary, echo=FALSE, message=FALSE, warning=FALSE, results='asis'}
# function to generate summary table directly in report:
generate_report_summary_table <- function(params) {
  # create a values list like the one in app.R.
  values <- list(
    df_metadata = params$metadata,
    tree = params$tree_data,
    tree_metadata = params$tree_metadata,
    df_typing = params$sample_data$value$typing,
    amr = params$sample_data$value$amr,
    vir = params$sample_data$value$vir,
    snp_matrix = params$sample_data$value$snp_matrix,
    df_stats = params$sample_data$value$df_stats,
    df_mlst = params$sample_data$value$df_mlst,
    score_matrix = params$sample_data$value$score_matrix,
    amr_genes = params$sample_data$value$amr_genes,
    snp_data = params$sample_data$value$snp_data,
    df_inctyper = params$sample_data$value$df_inctyper
  )
  # call the same function used in the Shiny app.
  return(generate_tabular_summary(values))
}


tryCatch({
  # generate summary table.
  summary_table <- generate_report_summary_table(params)
  if (!is.null(summary_table) && nrow(summary_table) > 0) {
    cat("# Genomic Summary Table\n\n")
    cat("> This integrated table combines data from all genomic analysis modules, providing a holistic view of each isolate's genomic characteristics, including metadata, typing information, AMR profiles, virulence factors, and assembly statistics. This table can be later merged with epidemiological data to complete metadata for each isolate. This table is available to download in various forms below. It can also be generated and downloaded in-app.\n\n")
    # printing the table using DT.
    DT::datatable(
      summary_table,
      options = list(
        pageLength = 10,
        scrollX = TRUE,
        autoWidth = TRUE,
        dom = 'Bfrtip',
        buttons = c('copy', 'csv', 'excel'),
        columnDefs = list(list(
          targets = "_all",
          render = JS("function(data, type, row) { return data == null ? 'NA' : data; }")
        ))
      ),
      rownames = FALSE,
      caption = "Integrated Genomic Summary",
      extensions = 'Buttons'
    )
  } else {
    cat("# Genomic Summary Table\n\n")
    cat("> Insufficient data to generate genomic summary table.\n\n")
  }
}, error = function(e) {
  cat("# Genomic Summary Table\n\n")
  cat("> An error occurred while generating the genomic summary table: ", e$message, "\n\n")
})
```

------------------------------------------------------------------------

# Complete Isolate Metadata

> This table shows metadata associated with each isolate analysed. It is important to understand that Pathogenwatch does not carry out analysis on genomes >1500 contigs and so only isolates with <1500 contigs proceed to analysis.

```{r sample_metadata, results='asis', echo=FALSE, message=FALSE, warning=FALSE}
# load & prepare metadata for display in the table: Using prepare_metadata_for_report function rather than clean_names() again which keeps the normalised uppercase column names intact for any utils functions that run later on.
df_metadata <- params$metadata %>%
  prepare_metadata_for_report() %>%
  add_parsed_dates()


if (!is.null(df_metadata) && nrow(df_metadata) > 0) {
  datatable(df_metadata, 
            options = list(pageLength = 10, lengthMenu = list(c(10, 25, 50, 100, -1), c('10', '25', '50', '100', 'All')), scrollX = TRUE), 
            caption = 'Isolate Metadata')
} else {
  cat("No metadata available.")
}
```

------------------------------------------------------------------------

# Assembly Statistics

> This table provides key genome assembly metrics for *V. cholerae* isolates analysed in this report. The highlighted metrics help assess assembly quality based on established benchmarks for *V. cholerae* genomes. A detailed description of all statistics are given below, however the four core indicators included in our quality assessment include:
>
> **N50:** A measure of assembly contiguity, or how well the genome is assembled into long, continuous stretches of DNA called contigs. It represents the length of the shortest contig that, along with all longer contigs, covers 50% of the total genome length. A higher N50 value generally indicates a better quality assembly with fewer gaps and more complete genome coverage. The closer the N50 comes to the size of a gene, the more likely it is that core genes may have only been partially or incorrectly assembled.
>
> **Number of Contigs:** The number of contigs in the assembly. This metric indicates fragmentation - fewer contigs suggest a more complete assembly. It is generally considered that an assembly is of relatively good quality if it consists of \<700 contigs. If the assembly has more contigs than this, it is of relatively poor quality and so may introduce errors into further bioinformatic analyses. Ideally this would match the number of chromosomes and plasmids in the genome assembly, though 10s or 100s of contigs is more typical. It's possible that an assembly with a well formed core can contain a lot of small contigs, and so it's best to use this number in conjunction with the N50 when making quality judgements.
>
> **Genome Length:** The length of the genome in nucleotide pairs, calculated by summing the lengths of the individual contigs. As a rough ‘rule of thumb’, an assembly size of between about 3.3 and 5.3 million base pairs or megabases (Mb) is considered reasonable for a *V. cholerae* genome. However, note that this an extremely rough rule of thumb, and may need to be revised in future when more is known about the diversity found in the species *V. cholerae*.
>
> **GC Content (%GC):** The percentage of the nucleotides that are either guanine or cytosine. Most species show little variance in their GC-AT ratio over the whole genome, so a significant deviation from that might indicate contamination or missing parts of the assembly. The expected GC content for V. cholerae (relative to the reference strain N16961) is approximately 47.5%, with a reasonably acceptable range of between about 41.3% and 48.6%. If an assembly has a genome size or GC content far outside the ranges specified here, it would be sensible to investigate whether said assembly likely contains contamination from another species’ DNA.

> Each of these columns has been individually colour-coded to assist in rapid quality assessment:
>
> 🟩 **Green =** within the ideal range for *V. cholerae*
>
> 🟨 **Yellow =** borderline/acceptable for *V. cholerae* but warrants caution
>
> 🟥 **Red =** outside acceptable thresholds for *V. cholerae*, indicating potential data quality issues
>
> Colour-coding is applied per cell for each metric in the table (not per row), allowing users to pinpoint exact quality weaknesses for each genome. The thresholds used here derive from the Vibriowatch Handbook - more information can be found at <a href="https://vibriowatch.readthedocs.io/en/latest/assemblies.html" target="_blank">Vibriowatch/assemblies</a>.

> **⚠️ Important Note on Assembly Metrics and SNP Accuracy:** Traditional assembly metrics (N50, contig count, genome length, GC content) assess the structural quality of genome assemblies but do not detect systematic sequencing errors that can introduce spurious single nucleotide polymorphisms (SNPs). Older chemistries pertaining to some long-read sequencing technologies (e.g., Oxford Nanopore) may produce assemblies with excellent traditional metrics while potentially harbouring high error rates that generate false SNPs. This can be particularly problematic for phylogenetic analysis and outbreak investigation in highly clonal lineages such as *V. cholerae* 7PET, where true isolates typically differ by only 0-20 SNPs. **If your assemblies show good traditional metrics but the phylogenetic tree (see below) displays unusually long branch lengths or high SNP distances between epidemiologically linked isolates, this could indicate sequencing errors rather than true genetic variation.** In such cases, consider validating key findings through alternative assembly approaches. Always critically evaluate the phylogenetic tree in conjunction with assembly statistics when interpreting genomic relationships.

> Other statistics shown here include:
>
> **CORE MATCHES:** The number core genes matched by the core library.
>
> **% CORE FAMILIES:** The percentage of core families matched. This can be useful for identifying genomes that are missing large sections or have been assigned to the wrong species, perhaps a closely related one.
>
> **% NON-CORE GENOME:** The percentage of the assembly that has not been assigned to a core gene.
>
> **NON-ATCG:** This is the number of non-ATCG characters in the assembly - 'N' for an uncertain nucleotide is a common occurrence. Again, the ideal is for there to be none present, and while their impact is minimal for most analyses, if there are more than a few hundred it could be indicative of an issue with sequencing or assembly.
>
> In addition to the quality checks being carried out here, it is highly recommended that a user runs their isolates through other completeness/contamination tools such as **CheckM**. CheckM provides a set of tools that were developed specifically to assess the quality of isolate genomes in terms of their completeness and presence/absence of contamination. More information on CheckM can be found here - <a href="https://github.com/Ecogenomics/CheckM" target="_blank">Ecogenomics/CheckM</a>

```{r, echo=FALSE, message=FALSE, warning=FALSE}
# Load assembly stats and build the QC table.
if (!is.null(params$sample_data$value$df_stats)) {
  df_stats <- params$sample_data$value$df_stats
  # Strip the % sign from the GC content column.
  gc_col <- names(df_stats)[toupper(names(df_stats)) == "% GC CONTENT" |
                             toupper(names(df_stats)) == "%_GC_CONTENT" |
                             toupper(names(df_stats)) == "% GC CONTENT"]
  if (length(gc_col) == 0) {
    gc_col <- names(df_stats)[names(df_stats) == "% GC CONTENT"]
  }
  # normalise_assembly_stats() maps it to "% GC CONTENT" - cover that and any make.names() variant.
  if ("% GC CONTENT" %in% names(df_stats)) {
    df_stats[["% GC CONTENT"]] <- as.numeric(
      gsub("%", "", df_stats[["% GC CONTENT"]], fixed = TRUE)
    )
  }
  # Drop the two Pathogenwatch internal columns that are not meaningful.
  cols_to_drop <- c("assemblyStats/QC", "assemblyStats/Core reference",
                    "assemblyStats.QC", "assemblyStats.Core.reference",
                    "QC", "Core reference", "Core.reference")
  df_stats <- df_stats[, !names(df_stats) %in% cols_to_drop, drop = FALSE]
  # Standardise column names for datatable (make.names handles spaces/slashes).
  colnames(df_stats) <- make.names(colnames(df_stats))
  # Reorder so the four QC columns sit immediately after the isolate name column, making them easy to read without horizontal scrolling. The name column is always first after normalise_assembly_stats().
  name_col  <- names(df_stats)[1]
  qc_cols   <- c("NO..CONTIGS", "N50", "GENOME.LENGTH", "X..GC.CONTENT")
  qc_cols   <- qc_cols[qc_cols %in% names(df_stats)]   
  other_cols <- setdiff(names(df_stats), c(name_col, qc_cols))
  df_stats  <- df_stats[, c(name_col, qc_cols, other_cols), drop = FALSE]
  datatable(df_stats,
            options = list(scrollX = TRUE, pageLength = 10),
            caption = "Assembly Statistics (coloured per metric)") %>%
    formatStyle(
      'N50',
      backgroundColor = styleInterval(c(150000, 250000),
                                      c('#f8d7da', '#fff3cd', '#d4edda'))
    ) %>%
    formatStyle(
      'NO..CONTIGS',
      backgroundColor = styleInterval(c(700, 800),
                                      c('#d4edda', '#fff3cd', '#f8d7da'))
    ) %>%
    formatStyle(
      'GENOME.LENGTH',
      backgroundColor = styleInterval(c(3100000, 3300000, 5300000, 5500000),
                                      c('#f8d7da', '#fff3cd', '#d4edda', '#fff3cd', '#f8d7da'))
    ) %>%
    formatStyle(
      'X..GC.CONTENT',
      backgroundColor = styleInterval(c(40, 41.3, 48.6, 50),
                                      c('#f8d7da', '#fff3cd', '#d4edda', '#fff3cd', '#f8d7da'))
    )
} else {
  cat("No stats data available.")
}
```

------------------------------------------------------------------------

# Typing

> This table shows lineage assignment & genotyping methods carried out on each isolate included in the analysis. From this, we can determine if an isolate is **7PET** or **non-7PET**. 7PET refers to the 7th Pandemic El Tor lineage of *V. cholerae*. More information on 7PET can be found here - <a href="https://pubmed.ncbi.nlm.nih.gov/27849586/" target="_blank">Origins of the current seventh cholera pandemic </a>.
>
> **PopPUNK** (Population Partitioning Using Nucleotide K-mers) is a tool used to cluster and analyse large sets of bacterial genomes. It groups DNA sequences without needing time-consuming sequence alignments. Therefore it provides a rapid mechanism for assigning lineages within species. PopPUNK is built into Pathogenwatch and allows us to classify our *V. cholerae* isolates into various PopPUNK clusters, which correspond to known lineages within the species. If the PopPUNK cluster of a *V. cholerae* isolate is **VC1**, then the isolate belongs to the current pandemic lineage (**7PET**). If the PopPUNK cluster of an isolate is not VC1 (but instead another VC number), there may still be a small possibility that the isolate belongs to the pandemic lineage. For example, if an isolate was sequenced using older Oxford Nanopore Technology (ONT) sequencing chemistries, it may sometimes be difficult for PopPUNK to accurately identify the PopPUNK cluster, so the isolate may belong to the pandemic lineage but it may be difficult to determine this using PopPUNK. An example of the output it could produce could be a merged PopPUNK cluster (e.g. 1_823_923), or perhaps a 'novel' PopPUNK cluster (the current 'novel' PopPUNK cluster assignment in Pathogenwatch is VC1870). Please refer to the PopPUNK lineage reference table below to determine the correlations between PopPUNK clusters and other known lineages.
>
> **Geno7PET** is a second, independent typing scheme reported alongside the PopPUNK cluster, and it answers a different question. PopPUNK asks *whether* an isolate belongs to the pandemic lineage; Geno7PET asks *where within* 7PET it sits. Since the 1960s, the 7PET pandemic lineage has split into many sublineages (e.g. AFR10/T10, AFR15/T15, BD-2), and Geno7PET is an *in silico* genotyping method for assigning 7PET genomes to those sublineages, based on **signature SNPs** (single nucleotide polymorphisms) for each sublineage. Each genome is assigned to a hierarchical, dot-delimited **Geno7PET class** that corresponds to a known 7PET sublineage - for example, 7PET sublineage AFR10/T10 is classified as Geno7PET class `3.1.4`. Further details of the method are available here - <a href="https://github.com/avrilcoghlan/geno7PET" target="_blank">geno7PET</a>.
>
> The classes are nested and read from left to right - `3.1.1.2.1` is a subdivision of `3.1.1.2`, which is a subdivision of `3.1.1`, and so on - so the more levels a class has, the more finely the isolate has been placed. The first level corresponds to the classical **wave** structure of the seventh pandemic: classes beginning `1` are wave 1, `2` are wave 2, and `3` are wave 3, within which most contemporary epidemic strains fall. A class ending in **.0** denotes a genome that belongs to the parent class but cannot be resolved into any of that class's named daughter classes - it is basal or unplaced within that group (for example, `3.1.2.0` is a BD-2 genome that cannot be placed more precisely). Many Geno7PET classes correspond to sublineages and clades that already have names in the cholera literature: the intercontinental transmission events into Africa (**AFR9/T9** through **AFR15/T15**), the Bangladeshi **BD-1**, **BD-2** and **BD-3** sublineages, and the wave 1/2/3 division of the pandemic itself. The Geno7PET Sublineage Reference Table below gives that correspondence for every class the scheme can return, together with the number of genomes of each class within the Vibriowatch reference data set of 6,014 genomes. A Geno7PET result is only meaningful for an isolate that actually belongs to 7PET. In Pathogenwatch, the 7PET lineage corresponds to PopPUNK cluster **VC1**, so the Geno7PET class is only displayed for genomes that have been assigned to that cluster. 
>
> **ST69** is one of the sequence types (STs) often seen for the 7PET lineage of *V. cholerae*. Another ST that is sometimes seen for 7PET is **ST515**. If an isolate is ST69 or ST515, it very likely belongs to the pandemic lineage. Also, note that if an isolate is not ST69 or ST515, it may still be possible that the isolate belongs to the pandemic lineage but has a very rare ST for the pandemic lineage. The ST is calculated based on Multi-Locus Sequence Typing Analysis (MLST); more information is provided below.
>
> *V. cholerae* is classified into over 200 serogroups based on variations in their O antigens. While many serogroups exist, only two, **O1** and **O139**, are known to cause cholera epidemics and are characterised by producing cholera toxin. Serogroups other than O1 and O139 are generally designated as non-O1, non-O139, or nonagglutinating vibrios (NAGs) and may cause mild diarrhoeal illness but are not associated with cholera epidemics. The serogroup reported in the Typing table is predicted *in silico* by **Vista**, the same *V. cholerae* annotation tool that produces the virulence results later in this report. The O antigen a strain expresses is determined by its O-antigen biosynthesis gene cluster, and O1 and O139 isolates each carry their own distinctive cluster - so epidemic-associated serogroups can be predicted from the genome. Vista infers the serogroup from which of those serogroup-specific gene sets the genome carries; a genome carrying neither the O1 nor the O139 cluster is reported as non-O1/non-O139. Note that this is a genomic prediction rather than a laboratory serotyping result. More information on Vista can be found here - <a href="https://cgps.gitbook.io/pathogenwatch/technical-descriptions-of-analysis-tools/lineage-and-genotyping/vista" target="_blank">Pathogenwatch/Vista</a>.

<br>

```{r poppunk-reference-table, results='asis', echo=FALSE, message=FALSE, warning=FALSE}
# PopPUNK Lineage Reference Table, is generated from POPPUNK_LINEAGE_REFERENCE in utils.R so it ALWAYS matches the annotation that
# poppunk_lineage_label function puts in tree tooltips & map popups.
poppunk_ref <- POPPUNK_LINEAGE_REFERENCE
names(poppunk_ref) <- c("PopPUNK cluster(s)", "Described lineage")
cat("<details>\n\n")
cat("<summary><strong>📘 PopPUNK Lineage Reference Table</strong> (click to expand)</summary>\n\n")
cat("<br>\n\n")
cat(knitr::kable(poppunk_ref, format = "markdown", align = c("l", "l"), row.names = FALSE), sep = "\n")
cat("\n\n<br>\n\n")
cat("</details>\n\n")
```

<br>

```{r geno7pet-reference-table, results='asis', echo=FALSE, message=FALSE, warning=FALSE}
# Geno7PET reference table, generated from GENO7PET_SUBLINEAGE_REFERENCE in utils.R so the class list, genome counts & literature
# correspondences match what geno7pet_sublineage_label function appends elsewhere. 
geno7pet_ref <- GENO7PET_SUBLINEAGE_REFERENCE
geno7pet_ref$n_genomes <- format(geno7pet_ref$n_genomes, big.mark = ",", trim = TRUE)
names(geno7pet_ref) <- c("Geno7PET class",
                         "Genomes in Vibriowatch reference set (n = 6,014)",
                         "Correspondence to previously named 7PET sublineage(s) or clade(s)")
cat("<details>\n\n")
cat("<summary><strong>🧬 Geno7PET Sublineage Reference Table</strong> (click to expand)</summary>\n\n")
cat("<br>\n\n")
cat(knitr::kable(geno7pet_ref, format = "markdown", align = c("l", "r", "l"), row.names = FALSE), sep = "\n")
cat("\n\n<br>\n\n")
cat("</details>\n\n")
```

<br>

```{r typing, echo=FALSE, message=FALSE, warning=FALSE}
# load in data & print table: clean_names() here is intentional - this is purely for display purposes and the typing data used for GTFCC logic elsewhere comes directly from params - not from this local df_typing variable.
if (!is.null(params$sample_data$value$typing)) {
  df_typing <- params$sample_data$value$typing %>%
    clean_names()
  # remove REFERENCE column as this is not used for sublineage determination anymore.
  if ("reference" %in% names(df_typing)) {
    df_typing <- df_typing %>% select(-reference)
  }
  datatable(df_typing, options = list(pageLength = 10, lengthMenu = list(c(10, 25, 50, 100, -1), c('10', '25', '50', '100', 'All')), scrollX = TRUE), caption = 'Typing')
} else {
  cat("No typing data available.")
}
```

> In addition to this, **PlasmidFinder** results are given in the table below. PlasmidFinder is a tool used by Pathogenwatch that uses the PlasmidFinder database and BLAST to identify the contigs containing an Inc reference gene. The genus assignment from Speciator is used to select which PlasmidFinder library to search and a threshold of \>=90% identity with E-value \<1e-35 used to gather matches. If there is no plasmid detected by PlasmidFinder in the isolates, this table will notify that no plasmid activity has been detected. PlasmidFinder documentation can be found here - <a href="https://journals.asm.org/doi/10.1128/aac.02412-14?url_ver=Z39.88-2003&rfr_id=ori%3Arid%3Acrossref.org&rfr_dat=cr_pub++0pubmed" target="_blank">PlasmidFinder</a>. It is important to note here that Pathogenwatch and its PlasmidFinder tool only detect plasmids. Other mobile genetic elements of interest (such as ICE/SXT which are important vectors for AMR genes in *V. cholerae*) are not specifically tested for, and should be determined through methods external to Pathogenwatch.

```{r inctyper, results='asis', echo=FALSE, message=FALSE, warning=FALSE}
# PlasmidFinder results table (previously called Inctyper in previous Pathogenwatch V).
tryCatch({
  if (!is.null(params$sample_data$value$df_inctyper)) {
    df_inctyper <- params$sample_data$value$df_inctyper %>%
      clean_names()
    cols_to_drop <- c("genome_id", "group")
    cols_to_drop <- cols_to_drop[cols_to_drop %in% names(df_inctyper)]
    if (length(cols_to_drop) > 0) {
      df_inctyper <- df_inctyper[, !names(df_inctyper) %in% cols_to_drop, drop = FALSE]
    }
    # Rename genome_name.
    if ("genome_name" %in% names(df_inctyper)) {
      df_inctyper <- df_inctyper %>% rename(name = genome_name)
    }
    datatable(df_inctyper,
              options = list(pageLength = 10, lengthMenu = list(c(10, 25, 50, 100, -1), c('10', '25', '50', '100', 'All')), scrollX = TRUE),
              caption = 'PlasmidFinder Results')
  } else {
    cat("PlasmidFinder table is empty, indicating no plasmid activity was detected in the isolates. However, it is highly recommended to run your isolates through additional databases for higher confidence.")
  }
}, error = function(e) {
  cat("> No PlasmidFinder data available\n\n")
})
```

```{r, inctyper-2, results='asis', echo=FALSE, message=FALSE, warning=FALSE}
cat(glue("> Given at least one analysis isolate possesses a plasmid (fragment or complete), the PlasmidFinder table includes the following fields with one row per matched reference gene: \n>\n> **name** - The name of the assembly. \n>\n> **Contig** - The name of the contig containing the Inc/Rep match. \n>\n> **Match ID** - The name of the matched representative gene. \n>\n> **Inc Match** - The Inc/Rep group of the match. \n>\n> **Percent Identity** - The percent identity of the match as calculated by BLAST. \n>\n> **Match Coverage** - The percentage coverage of the reference gene that has been matched. \n>\n> **Contig Start** - Start location of the BLAST match in the query contig. \n>\n> **Contig End** - End location of the BLAST match in the query contig. \n>\n> **Reference Start** - Start location of the BLAST match in the reference Inc/Rep gene. \n>\n> **Reference End** - End location of the BLAST match in the reference Inc/Rep gene."), "\n")
```

------------------------------------------------------------------------

# Multi-Locus Sequence Typing (MLST)

> This table expands on the MLST profile column in the Typing section, giving each housekeeping gene name.
>
> MLST schemes are based around a community-agreed set of **7 housekeeping gene loci** present in all strains of the species. A database of validated allele sequences is maintained for each locus and a code assigned to each one. An "ST" code is then generated from the unique combination alleles. The schemes supported by Pathogenwatch are provided by PubMLST, while an in-house search tool is used to rapidly but accurately assign the correct MLST assignment. Novel allele and MLST codes are indicated by the "\*" character at the start of the code. It may also contain letters instead of numbers. Novel loci codes will be consistent between releases, unless replaced by an assignment from the host scheme.
>
> It is important to recall here that **ST69** is one of the STs representative of the 7PET lineage of *V. cholerae*, along with **ST515**, however less frequently.

```{r mlst, echo=FALSE, message=FALSE, warning=FALSE}
# load MLST data for display: clean_names function converts "Genome ID" -> "genome_id", "Genome Name" -> "genome_name", "Version" -> "version". Only the hash ID % software version are dropped - genome_name is the isolate identifier & must be kept.
if (!is.null(params$sample_data$value$df_mlst)) {
  df_mlst <- params$sample_data$value$df_mlst %>%
    clean_names()
  cols_to_drop <- c("genome_id", "version")
  cols_to_drop <- cols_to_drop[cols_to_drop %in% names(df_mlst)]
  if (length(cols_to_drop) > 0) {
    df_mlst <- df_mlst[, !names(df_mlst) %in% cols_to_drop, drop = FALSE]
  }
  if ("genome_name" %in% names(df_mlst)) {
    df_mlst <- df_mlst %>% rename(name = genome_name)
  }
  datatable(df_mlst,
            options = list(pageLength = 10, lengthMenu = list(c(10, 25, 50, 100, -1), c('10', '25', '50', '100', 'All')), scrollX = TRUE),
            caption = 'MLST')
} else {
  cat("No MLST data available.")
}
```

------------------------------------------------------------------------

# Score Matrix

> This heatmap represents the final score matrix used to build the neighbour-joining collection trees. The score is the number of differences normalised by the percentage of the core matched, and so is typically almost identical to the number of differences. The Score Matrix essentially quantifies the pairwise genetic distances between isolates and so, when presented on a heatmap, it can be useful for uncovering patterns of similarity or diversity between isolates within a collection. The values typically represent:

> **1)** The number of Single Nucleotide Polymorphisms (SNPs) or allelic differences between two genomes.
>
> **2)** 0 means two genomes are identical at the compared loci.
>
> **3)** Higher numbers = greater genetic divergence.

```{r score-matrix, echo=FALSE, message=FALSE, warning=FALSE, fig.width=12, fig.height=10}
# load in data & create heatmap for the score matrix:
if (!is.null(params$sample_data$value$score_matrix)) {
  score_matrix <- params$sample_data$value$score_matrix
  tryCatch({
    if (!is.matrix(score_matrix) || is.null(rownames(score_matrix)) || all(rownames(score_matrix) == "") || 
        any(grepl("^[0-9]+$", rownames(score_matrix)))) {
      if (ncol(score_matrix) > 1) {
        rownames(score_matrix) <- score_matrix[[1]]
        score_matrix <- score_matrix[, -1]
      }
      score_matrix <- as.matrix(score_matrix)
    }
    hc_row <- hclust(dist(score_matrix), method = "complete")
    hc_col <- hclust(dist(t(score_matrix)), method = "complete")
    row_order <- hc_row$order
    col_order <- hc_col$order
    ordered_matrix <- score_matrix[row_order, col_order]
    heatmaply(ordered_matrix,
              colors = viridisLite::inferno(100),
              main = "Interactive Score Matrix",
              hide_colorbar = FALSE, 
              showticklabels = c(TRUE, TRUE),
              grid_color = NA, 
              grid_width = 0,
              dendrogram = FALSE,
              cluster_rows = FALSE,
              cluster_cols = FALSE)
  }, error = function(e) {
    cat("Error creating score matrix heatmap:", e$message, "\n")
    cat("Attempting alternative approach...\n")
    tryCatch({
      if (is.data.frame(score_matrix)) {
        first_col <- score_matrix[[1]]
        if (is.character(first_col) || is.factor(first_col)) {
          mat <- as.matrix(score_matrix[, -1])
          rownames(mat) <- score_matrix[[1]]
          score_matrix <- mat
        } else {
          score_matrix <- as.matrix(score_matrix)
        }
      }
      pheatmap(score_matrix,
               main = "Score Matrix",
               color = colorRampPalette(colors = viridisLite::inferno(10))(100),
               cluster_rows = TRUE,
               cluster_cols = TRUE,
               fontsize_row = 7,
               fontsize_col = 7,
               border_color = NA)  
    }, error = function(e2) {
      cat("Both visualisation attempts failed:", e2$message, "\n")
      cat("Displaying as table instead.\n\n")
      DT::datatable(score_matrix, options = list(pageLength = 10, lengthMenu = list(c(10, 25, 50, 100, -1), c('10', '25', '50', '100', 'All')), scrollX = TRUE))
    })
  })
} else {
  cat("No score matrix data available.")
}
```

------------------------------------------------------------------------

# Virulence

> Vista is a virulence and genotype annotation tool for *V. cholerae*. The Vista tool provides biotype, and serogroup assignments, along with identification of virulence markers and functionally associated clusters of virulence genes.
>
> **How it works:** Submitted genomes are searched against a library of representative genes using blastn along with curated E-value and percent identity thresholds. These matches are then used to infer the genotypes and presence of known virulence factors in *V. cholerae*. For more information about how Pathogenwatch calculates virulence, please see here - <a href="https://cgps.gitbook.io/pathogenwatch/technical-descriptions-of-analysis-tools/lineage-and-genotyping/vista" target="_blank">Pathogenwatch/Vista</a>. 
>
> The below heatmap and table represent virulence genes/clusters that are either present, incomplete, or not found in the isolates. Present indicates that the virulence gene or gene cluster is present in its entirety. Incomplete indicates that the virulence gene in question may be truncated or interrupted and thus only partly present, or in the case of a virulence gene cluster it may be missing some key genes within that cluster. Not found indicates that the virulence gene or the entirity of the virulence gene cluster has not been found in the isolate.
Important *V. cholerae* virulence genes/clusters are listed first: **ctxA** and **ctxB**, followed by the **VPI-1 genomic island** (shown as the **TCP cluster** in older Pathogenwatch outputs). *ctxA* and *ctxB* each encode the subunits required to produce the cholera toxin. The toxin-coregulated pilus (TCP) gene cluster is carried on the *Vibrio* pathogenicity island VPI-1, so the presence or absence of VPI-1 is an important indicator of virulence potential. TCP is a type IV pilus that allows the bacteria to colonise the intestine, and it is also the receptor for CTXΦ, the bacteriophage that carries the cholera toxin genes. The information presented in the heatmap derives from the table given below (click to expand).


```{r virulence, echo=FALSE, message=FALSE, warning=FALSE, fig.width=12, fig.height=10}
# virulence heatmap.
if (!is.null(params$sample_data$value$vir)) {
  tryCatch({
    vir <- params$sample_data$value$vir
    exclude_cols <- c()
    meta_patterns <- c("genome.*name", "genome.*id", "library.*version", "version", "name", "id", "Genome Name", "Genome ID", "Library Version", "Version", "genome.name", "genome.id", "library.version", "Genome.Name", "Genome.Id", "Library.Version")
    for (col in names(vir)) {
      if (any(sapply(meta_patterns, function(pattern) grepl(pattern, col, ignore.case = TRUE)))) {
        exclude_cols <- c(exclude_cols, col)
      }
    }
    # find the isolate-name column:
    name_col <- NULL
    for (pattern in c("Genome Name", "Genome.Name", "genome.name", "name", "NAME")) {
      matches <- grep(pattern, names(vir), ignore.case = TRUE)
      if (length(matches) > 0) {
        name_col <- names(vir)[matches[1]]
        break
      }
    }
    if (is.null(name_col)) {
      name_col <- names(vir)[1]
      message("No name column identified, using first column: ", name_col)
    } else {
      message("Using name column: ", name_col)
    }
    # make sure the name column itself isnt on the exclude list.
    exclude_cols <- setdiff(exclude_cols, name_col)
    message("Columns to exclude from virulence heatmap: ", paste(exclude_cols, collapse = ", "))
    # reduce to just the virulence-gene columns and set row names from the isolate name column.
    virulence_clean <- vir %>%
      select(all_of(name_col), everything()) %>%
      select(-any_of(exclude_cols)) %>%
      column_to_rownames(var = name_col)
    if (ncol(virulence_clean) == 0) {
      stop("No virulence-gene columns found after excluding metadata columns")
    }
    message("Virulence columns retained: ", paste(names(virulence_clean), collapse = ", "))
    # reorder so the key virulence factors come first.
    priority_columns <- c("ctxA", "ctxB", "VPI-1 genomic island", "TCP cluster")
    all_columns <- colnames(virulence_clean)
    remaining_columns <- setdiff(all_columns, priority_columns)
    new_column_order <- intersect(c(priority_columns, remaining_columns), all_columns)
    virulence_clean <- virulence_clean[, new_column_order]
    # recode the categorical values to numeric for the heatmap. 
    virulence_numeric <- virulence_clean
    for (col in names(virulence_numeric)) {
      virulence_numeric[[col]] <- case_when(
        toupper(as.character(virulence_numeric[[col]])) == "PRESENT"    ~ 2,
        toupper(as.character(virulence_numeric[[col]])) == "INCOMPLETE" ~ 1,
        toupper(as.character(virulence_numeric[[col]])) == "NOT FOUND"  ~ 0,
        TRUE ~ NA_real_
      )
    }
    virulence_numeric <- as.matrix(virulence_numeric)
    # colour scheme 
    present_vals   <- sort(unique(as.vector(virulence_numeric[!is.na(virulence_numeric)])))
    has_present    <- 2 %in% present_vals
    has_incomplete <- 1 %in% present_vals
    has_not_found  <- 0 %in% present_vals
    if (has_present && has_incomplete && has_not_found) {
      hm_colours <- c("#e0e0e0", "#ffd700", "#d32f2f"); hm_limits <- c(0, 2); override_colour <- NULL
    } else if (has_present && has_incomplete) {
      hm_colours <- c("#ffd700", "#d32f2f"); hm_limits <- c(1, 2); override_colour <- NULL
    } else if (has_present && has_not_found) {
      hm_colours <- c("#e0e0e0", "#d32f2f"); hm_limits <- c(0, 2); override_colour <- NULL
    } else if (has_incomplete && has_not_found) {
      hm_colours <- c("#e0e0e0", "#ffd700"); hm_limits <- c(0, 1); override_colour <- NULL
    } else if (has_present) {
      hm_colours <- c("#e0e0e0", "#ffd700", "#d32f2f"); hm_limits <- c(0, 2); override_colour <- "#d32f2f"
    } else if (has_incomplete) {
      hm_colours <- c("#e0e0e0", "#ffd700", "#d32f2f"); hm_limits <- c(0, 2); override_colour <- "#ffd700"
    } else {
      hm_colours <- c("#e0e0e0", "#ffd700", "#d32f2f"); hm_limits <- c(0, 2); override_colour <- "#e0e0e0"
    }
    p <- heatmaply(
      virulence_numeric,
      xlab = "Virulence Factors",
      ylab = "Genomes",
      main = "Virulence Profile",
      colors = hm_colours,
      limits = hm_limits,
      row_dend_left = FALSE,
      dendrogram = "none",
      showticklabels = c(TRUE, TRUE),
      grid_color = "white",
      hide_colorbar = TRUE,
      plot_width = NULL,
      plot_height = NULL,
      custom_hovertext = NULL,
      margins = c(60, 100, 40, 120)
    )
    if (!is.null(override_colour)) {
      p$x$data[[1]]$colorscale <- list(c(0, override_colour), c(1, override_colour))
    }
    # legend annotations.
    p$x$layout$annotations <- c(
      p$x$layout$annotations,
      list(
        list(x = 1.02, y = 1.05, xref = "paper", yref = "paper",
             text = "<b>Legend</b>", showarrow = FALSE,
             xanchor = "left", font = list(size = 12)),
        list(x = 1.02, y = 0.95, xref = "paper", yref = "paper",
             text = "■", showarrow = FALSE, xanchor = "left",
             font = list(size = 20, color = "#d32f2f")),
        list(x = 1.05, y = 0.95, xref = "paper", yref = "paper",
             text = "Present", showarrow = FALSE, xanchor = "left",
             font = list(size = 11)),
        list(x = 1.02, y = 0.88, xref = "paper", yref = "paper",
             text = "■", showarrow = FALSE, xanchor = "left",
             font = list(size = 20, color = "#ffd700")),
        list(x = 1.05, y = 0.88, xref = "paper", yref = "paper",
             text = "Incomplete", showarrow = FALSE, xanchor = "left",
             font = list(size = 11)),
        list(x = 1.02, y = 0.81, xref = "paper", yref = "paper",
             text = "■", showarrow = FALSE, xanchor = "left",
             font = list(size = 20, color = "#e0e0e0")),
        list(x = 1.05, y = 0.81, xref = "paper", yref = "paper",
             text = "Not found", showarrow = FALSE, xanchor = "left",
             font = list(size = 11))
      )
    )
    p
  }, error = function(e) {
    message("Error in virulence heatmap creation: ", e$message)
    cat("Unable to create virulence heatmap due to an error: ", e$message,
        ". Please check the format of your virulence data.")
  })
} else {
  cat("No virulence data available.")
}


if (!is.null(vir)) {
  vir_dt <- DT::datatable(
    vir,
    options = list(pageLength = 10, lengthMenu = list(c(10, 25, 50, 100, -1), c('10', '25', '50', '100', 'All')), scrollX = TRUE),
    caption = 'Virulence Profile Table'
  )
  htmltools::browsable(
    htmltools::tagList(
      tags$div(class = "panel panel-default",
        tags$div(class = "panel-heading", role = "tab", id = "headingVIR",
          tags$h4(class = "panel-title",
            tags$a("📋 Virulence Profile Table (click to expand)",
                   "data-toggle" = "collapse", href = "#collapseVIR", `aria-expanded` = "false", `aria-controls` = "collapseVIR")
          )
        ),
        tags$div(id = "collapseVIR", class = "panel-collapse collapse", role = "tabpanel", `aria-labelledby` = "headingVIR",
          tags$div(class = "panel-body", vir_dt)
        )
      )
    )
  )
} else {
  cat("No virulence data available to display in table format.")
}
```

------------------------------------------------------------------------

# Predicted Antimicrobial Resistance Profile

> The predicted antimicrobial resistance (AMR) profile - i.e. the antibiotics for which potential resistance phenotypes inferred from the genotypic information have been identified for each assembly - is shown in this interactive heatmap and table.
>
> The heatmap is showing predicted AMR profiles for *V. cholerae* analysis isolates across various antibiotics. Resistance levels are colour-coded as seen in the legend, with genomes on the y-axis and antibiotics on the x-axis. Resistant indicates that all components for a particular AMR mechanism known to confer resistance to a known antibiotic are present in the isolate. Intermediate (partial resistance) indicates that some, but not all, components for a particular AMR mechanism known to confer resistance to a known antibiotic are present in the isolate. Not found indicates that no components for a particular AMR mechanism known to confer resistance to a known antibiotic are present in the isolate. The first 3 antibiotics listed are frontline antibiotics for the treatment of cholera (according to the GTFCC) - **Doxycycline**, **Azithromycin**, and **Ciprofloxacin** [2]. These make up the Frontline AMR scores generated in the sections below. Other antibiotics commonly used to treat cholera include **Tetracycline**. Particular attention should be placed on predicted resistance to these antibiotics specifically. The information shown in the heatmap derives from the table given below (click to expand).
>
> It is important to highlight that these are predictions based on the genomic data available, and should be confirmed by antimicrobial susceptibility testing protocols in the laboratory. As a genomic report card, VibReport's AMR displays always reflect Pathogenwatch's genomic predictions - if you have already determined the AMR phenotypes for each isolate based on laboratory testing protocols and included them in the private metadata uploaded, this observed data does not replace or override the predicted AMR profile shown here. Instead, it is compared against these genotypic-based predictions in the phenotype-genotype concordance section, so you can see whether your laboratory-observed results agree with Pathogenwatch's genomic predictions. Consolidation between laboratory-proven AMR phenotypes and predicted AMR profiles from genotypic data is highly recommended, if both data are readily available. For more information on the Pathogenwatch AMR prediction mechanism, please see here - <a href="https://cgps.gitbook.io/pathogenwatch/technical-descriptions-of-analysis-tools/antimicrobial-resistance-prediction/pw-amr" target="_blank">Pathogenwatch/AMR-prediction</a>. In addition to this, the code built into the Pathogenwatch AMR library which determines the predicted AMR profiles of *V. cholerae* isolates based on specific gene or SNP presence/absence can be found here - <a href="https://github.com/pathogenwatch/amr-libraries/blob/main/666.toml" target="_blank">github.com/pathogenwatch/amr-libraries/blob/main/666.toml</a>.

```{r amr-profile, echo=FALSE, message=FALSE, warning=FALSE, fig.width=12, fig.height=10}
# load in data & create heatmap for AMR profile:
if (!is.null(params$sample_data$value$amr)) {
  tryCatch({
    amr <- params$sample_data$value$amr
    exclude_cols <- c()
    meta_patterns <- c("genome.*name", "genome.*id", "library.*version", "version", "name", "id", "Genome Name", "Genome ID", "Library Version", "Version", "genome.name", "genome.id", "library.version", "Genome.Name", "Genome.Id", "Library.Version")
    for (col in names(amr)) {
      if (any(sapply(meta_patterns, function(pattern) grepl(pattern, col, ignore.case = TRUE)))) {
        exclude_cols <- c(exclude_cols, col)
      }
    }
    # making sure we have at least one name column for rownames.
    name_col <- NULL
    for (pattern in c("Genome Name", "Genome.Name", "genome.name", "name", "NAME")) {
      matches <- grep(pattern, names(amr), ignore.case = TRUE)
      if (length(matches) > 0) {
        name_col <- names(amr)[matches[1]]
        break
      }
    }
    # if theres no name column found, use the first column.
    if (is.null(name_col)) {
      name_col <- names(amr)[1]
      message("No name column identified, using first column: ", name_col)
    } else {
      message("Using name column: ", name_col)
    }
    # remove name_col from exclude_cols if it was added.
    exclude_cols <- setdiff(exclude_cols, name_col)
    message("Columns to exclude from visualisation: ", paste(exclude_cols, collapse=", "))
    # select ONLY antibiotic columns (excluding metadata columns).
    amr_clean <- amr %>%
      select(all_of(name_col), everything()) %>%
      select(-any_of(exclude_cols)) %>%
      column_to_rownames(var = name_col)
    # check if we have any antibiotic columns left.
    if (ncol(amr_clean) == 0) {
      stop("No antibiotic columns found after excluding metadata columns")
    }
    message("Antibiotic columns retained: ", paste(names(amr_clean), collapse=", "))
    # need to rearrange order of antibiotics so that priority antibiotics are first.
    priority_columns_amr <- c("Doxycycline", "Azithromycin", "Ciprofloxacin", "Tetracycline")
    all_columns_amr <- colnames(amr_clean)
    remaining_columns_amr <- setdiff(all_columns_amr, priority_columns_amr)
    new_column_order_amr <- c(priority_columns_amr, remaining_columns_amr)
    amr_clean <- amr_clean[, new_column_order_amr]
    # convert to numeric.
    amr_numeric <- amr_clean
    for (col in names(amr_numeric)) {
      amr_numeric[[col]] <- case_when(
        toupper(as.character(amr_numeric[[col]])) == "RESISTANT" ~ 2,
        toupper(as.character(amr_numeric[[col]])) == "INTERMEDIATE" ~ 1,
        toupper(as.character(amr_numeric[[col]])) == "NOT_FOUND" ~ 0,
        TRUE ~ NA_real_
      )
    }
  # convert -> matrix.
    amr_numeric <- as.matrix(amr_numeric)
    present_vals    <- sort(unique(as.vector(amr_numeric[!is.na(amr_numeric)])))
    has_resistant   <- 2 %in% present_vals
    has_intermediate <- 1 %in% present_vals
    has_not_found   <- 0 %in% present_vals
    if (has_resistant && has_intermediate && has_not_found) {
      hm_colours <- c("#e0e0e0", "#ffd700", "#d32f2f")
      hm_limits <- c(0, 2)
      override_colour <- NULL
    } else if (has_resistant && has_intermediate) {
      hm_colours <- c("#ffd700", "#d32f2f")
      hm_limits <- c(1, 2)
      override_colour <- NULL
    } else if (has_resistant && has_not_found) {
      hm_colours <- c("#e0e0e0", "#d32f2f")
      hm_limits <- c(0, 2)
      override_colour <- NULL
    } else if (has_intermediate && has_not_found) {
      hm_colours <- c("#e0e0e0", "#ffd700")
      hm_limits <- c(0, 1)
      override_colour <- NULL
    } else if (has_resistant) {
      hm_colours <- c("#e0e0e0", "#ffd700", "#d32f2f")
      hm_limits <- c(0, 2)
      override_colour <- "#d32f2f"
    } else if (has_intermediate) {
      hm_colours <- c("#e0e0e0", "#ffd700", "#d32f2f")
      hm_limits <- c(0, 2)
      override_colour <- "#ffd700"
    } else {
      hm_colours <- c("#e0e0e0", "#ffd700", "#d32f2f")
      hm_limits <- c(0, 2)
      override_colour <- "#e0e0e0"
    }
    p <- heatmaply(
      amr_numeric,
      xlab = "Antibiotics",
      ylab = "Genomes",
      main = "AMR Profile",
      colors = hm_colours,
      limits = hm_limits,
      row_dend_left = FALSE,
      dendrogram = "none",
      showticklabels = c(TRUE, TRUE),
      grid_color = "white",
      hide_colorbar = TRUE,
      plot_width = NULL,
      plot_height = NULL,
      margins = c(60, 100, 40, 120)
    )
    if (!is.null(override_colour)) {
      p$x$data[[1]]$colorscale <- list(c(0, override_colour), c(1, override_colour))
    }
    # add custom legend using annotations.
    p$x$layout$annotations <- c(
      p$x$layout$annotations,
      list(
        list(x = 1.02, y = 1.05, xref = "paper", yref = "paper",
             text = "<b>Legend</b>", showarrow = FALSE,
             xanchor = "left", font = list(size = 12)),
        list(x = 1.02, y = 0.95, xref = "paper", yref = "paper",
             text = "■", showarrow = FALSE, xanchor = "left",
             font = list(size = 20, color = "#d32f2f")),
        list(x = 1.05, y = 0.95, xref = "paper", yref = "paper",
             text = "Resistant", showarrow = FALSE, xanchor = "left",
             font = list(size = 11)),
        list(x = 1.02, y = 0.88, xref = "paper", yref = "paper",
             text = "■", showarrow = FALSE, xanchor = "left",
             font = list(size = 20, color = "#ffd700")),
        list(x = 1.05, y = 0.88, xref = "paper", yref = "paper",
             text = "Intermediate", showarrow = FALSE, xanchor = "left",
             font = list(size = 11)),
        list(x = 1.02, y = 0.81, xref = "paper", yref = "paper",
             text = "■", showarrow = FALSE, xanchor = "left",
             font = list(size = 20, color = "#e0e0e0")),
        list(x = 1.05, y = 0.81, xref = "paper", yref = "paper",
             text = "Not found", showarrow = FALSE, xanchor = "left",
             font = list(size = 11))
      )
    )
    p
  }, error = function(e) {
    message("Error in AMR heatmap creation: ", e$message)
    # provide fallback visualisation / message.
    cat("Unable to create AMR heatmap due to an error: ", e$message, 
        ". Please check the format of your AMR data.")
  })
} else {
  cat("No AMR profile data available.")
}


# TABLE.
if (!is.null(amr)) {
  amr <- params$sample_data$value$amr %>%
    clean_names()
  cols_to_drop <- c("genome_id", "version", "library_version")
  cols_to_drop <- cols_to_drop[cols_to_drop %in% names(amr)]
  if (length(cols_to_drop) > 0) {
    amr <- amr[, !names(amr) %in% cols_to_drop, drop = FALSE]
  }
  if ("genome_name" %in% names(amr)) {
    amr <- amr %>% rename(NAME = genome_name)
  }
  amr_dt <- DT::datatable(
    amr,
    options = list(pageLength = 10, lengthMenu = list(c(10, 25, 50, 100, -1), c('10', '25', '50', '100', 'All')), scrollX = TRUE),
    caption = 'AMR Profile Table'
  )
  htmltools::browsable(
    htmltools::tagList(
      tags$div(class = "panel panel-default",
        tags$div(class = "panel-heading", role = "tab", id = "headingAMR",
          tags$h4(class = "panel-title",
            tags$a("📋 AMR Profile Table (click to expand)",
                   "data-toggle" = "collapse", href = "#collapseAMR", `aria-expanded` = "false", `aria-controls` = "collapseAMR")
          )
        ),
        tags$div(id = "collapseAMR", class = "panel-collapse collapse", role = "tabpanel", `aria-labelledby` = "headingAMR",
          tags$div(class = "panel-body", amr_dt)
        )
      )
    )
  )
} else {
  cat("No AMR data available to display in table format.")
}
```


```{r amr-concordance-header, results='asis', echo=FALSE}
# ONLY emit the concordance section if the metadata actually contains a phenotype column AND we have genotype data to compare against. Otherwise the whole section vanishes - same pattern as the AMR SNPs / Genes sections below...
.amr_data       <- params$sample_data$value$amr
.metadata_df    <- params$metadata
.pheno_col_candidates <- c(
  "amr_phenotype", "AMR_PHENOTYPE", "AMR.PHENOTYPE", "amr.phenotype",
  "AMR PHENOTYPE", "AMR Phenotype", "amr phenotype", "Amr Phenotype",
  "PHENOTYPE", "phenotype", "Phenotype",
  "AMR_PROFILE", "amr_profile",
  "resistance_profile", "RESISTANCE_PROFILE",
  "antimicrobial_phenotype", "ANTIMICROBIAL_PHENOTYPE"
)
.tested_col_candidates <- c(
  "amr_phenotype_tested", "AMR_PHENOTYPE_TESTED",
  "AMR.PHENOTYPE.TESTED", "amr.phenotype.tested",
  "AMR PHENOTYPE TESTED", "AMR Phenotype Tested",
  "tested_panel", "TESTED_PANEL",
  "phenotype_tested", "PHENOTYPE_TESTED"
)
.found_pheno_col  <- NULL
.found_tested_col <- NULL
if (!is.null(.metadata_df)) {
  for (cn in .pheno_col_candidates) {
    if (cn %in% names(.metadata_df)) { .found_pheno_col <- cn; break }
  }
  for (cn in .tested_col_candidates) {
    if (cn %in% names(.metadata_df)) { .found_tested_col <- cn; break }
  }
}
.show_concordance <- !is.null(.amr_data) &&
                     !is.null(.metadata_df) &&
                     !is.null(.found_pheno_col)
if (.show_concordance) {
  cat("\n------------------------------------------------------------------------\n\n")
  cat("# AMR Phenotype-Genotype Concordance\n\n")
  cat("> This section compares the AMR phenotype data supplied in the private metadata against the genotypic resistance markers detected by Pathogenwatch. Discordance is **informative, not erroneous**: a phenotype-only resistance may indicate a novel or uncharacterised resistance mechanism (or potential laboratory testing artefacts), while a genotype-only resistance may indicate a silent gene (e.g. the *catB9* note in the AMR Genes section below), potential regulatory disruption, or a potential laboratory testing artefact.\n>\n")
  cat("> The AMR resistance classification above is predicted resistance only and does not incorporate this phenotypic data. The concordance assessment below is supplementary evidence, intended for detailed technical review, showing whether your laboratory-observed results agree with the genomic prediction. A condensed one-line summary of this same comparison is also shown in the Level 2 report.\n\n")
  if (is.null(.found_tested_col)) {
    cat("> **Note on test panel:** No 'AMR_PHENOTYPE_TESTED' column was found in the metadata. The standard frontline panel (DOX, AZM, CIP) is assumed to have been tested for every isolate. Provide an 'AMR_PHENOTYPE_TESTED' column to specify per-isolate test panels for an airtight comparison.\n\n")
  }
}
```

```{r amr-concordance-summary-box, results='asis', echo=FALSE, message=FALSE, warning=FALSE}
if (exists(".show_concordance") && isTRUE(.show_concordance)) {
  tryCatch({
    concordance_df <- build_concordance_table(
      amr_data   = .amr_data,
      metadata   = .metadata_df,
      pheno_col  = .found_pheno_col,
      tested_col = .found_tested_col
    )
    if (!is.null(concordance_df) && nrow(concordance_df) > 0) {
      # summary box (counts).
      smry <- summarise_concordance(concordance_df)
      if (!is.null(smry) && smry$total > 0) {
        cat(glue::glue(
          "<div style='background:#f0f4f8; border-left:4px solid #036A99; ",
          "padding:12px 16px; margin:10px 0;'>",
          "<strong>Concordance summary:</strong> ",
          "{smry$total} phenotype-genotype antibiotic pairs evaluated across ",
          "{smry$n_isolates} isolate(s). ",
          "{smry$concordant} pairs ({format_pct_value(smry$pct)}%) were concordant. ",
          "<strong>{smry$pheno_only}</strong> showed phenotype-only resistance. ",
          "<strong>{smry$geno_only}</strong> showed genotype-only resistance. ",
          if (smry$partial > 0) glue::glue(" {smry$partial} showed partial discordance with intermediate genotype calls.") else "",
          if (!is.null(smry$not_assessable) && smry$not_assessable > 0) glue::glue(" A further {smry$not_assessable} pair(s) could not be assessed because no matching genotype data was available for the reported agent(s): {smry$not_assessable_agents}.") else "",
          # disclose any panel that was assumed rather than lab-specified, so an inferred susceptible call is never
          # read as a lab-confirmed one. Empty string when every panel came from the user's own tested column.
          if (nzchar(describe_tested_provenance(smry)))
            glue::glue("<br><em style='font-size:0.92em;'>{describe_tested_provenance(smry)}</em>")
          else "",
          "</div>\n"
        ))
      }
    # highlight anything in the phenotype field we couldnt recognise at all, so it is visible rather than dropped.
      .unmatched <- attr(concordance_df, "unmatched_tokens")
      if (!is.null(.unmatched) && length(.unmatched) > 0) {
        cat(glue::glue(
          "> **Unrecognised phenotype token(s):** {paste(.unmatched, collapse = ', ')}. ",
          "These appeared in the phenotype field but matched no entry in the controlled vocabulary and were not assessed - ",
          "check for typos.\n\n"
        ))
      }
      # discordant-rows-only table by default - users can clear the filter to see concordant rows too. This keeps the default view focused on whats actionable.
      discordant_only <- concordance_df %>%
        dplyr::filter(category %in% c("Phenotype-only R",
                                      "Genotype-only R",
                                      "Possible discordance (S/I)",
                                      "Concordant (R/I)",
                                      "Not in genotype panel"))
      display_df <- if (nrow(discordant_only) > 0) discordant_only else concordance_df
      conc_dt <- DT::datatable(
        display_df %>%
          # how this isolate's tested panel was arrived at - appended last so the existing
          # columnDefs indices below keep pointing at Phenotype/Genotype/Category.
          dplyr::mutate(`Test panel` = dplyr::coalesce(
            unname(TESTED_SOURCE_LABELS[tested_source]), "Unknown")) %>%
          dplyr::select(Isolate = isolate, Antibiotic = full_name,
                        Abbreviation = abbr, Class = class,
                        `Phenotype` = phenotype_call,
                        `Genotype`  = genotype_call,
                        Category = category, Notes = notes,
                        `Test panel`),
        options = list(
          pageLength = 15, scrollX = TRUE,
          dom = 'Bfrtip', buttons = c('copy', 'csv', 'excel'),
          columnDefs = list(list(className = 'dt-center', targets = c(4:6, 8)))
        ),
        extensions = 'Buttons',
        rownames = FALSE,
        caption = htmltools::tags$caption(
          style = 'caption-side: top; text-align: left; color: #036A99; font-weight: bold;',
          if (nrow(discordant_only) > 0)
            "Discordant and unassessable antibiotic-isolate pairs (concordant pairs hidden by default)"
          else
            "All antibiotic-isolate pairs (no discordance detected)"
        )
      ) %>%
        DT::formatStyle('Category',
          backgroundColor = DT::styleEqual(
            c("Phenotype-only R", "Genotype-only R",
              "Possible discordance (S/I)", "Concordant (R/I)",
              "Not in genotype panel"),
            c("#ffe5e5",          "#fff3cd",
              "#fff3cd",          "#e8f4f8",
              "#e9ecef")
          )
        ) %>%
        DT::formatStyle('Phenotype',
          backgroundColor = DT::styleEqual(c("R", "S", "NT"),
                                           c("#f8d7da", "#d4edda", "#e9ecef"))
        ) %>%
        DT::formatStyle('Genotype',
          backgroundColor = DT::styleEqual(
            c("Resistant", "Intermediate", "Not found", "Absent from panel"),
            c("#f8d7da",   "#fff3cd",      "#d4edda",   "#e9ecef")
          )
        )
      htmltools::browsable(
        htmltools::tagList(
          tags$div(class = "panel panel-default",
            tags$div(class = "panel-heading", role = "tab", id = "headingConc",
              tags$h4(class = "panel-title",
                tags$a("📋 Phenotype-Genotype Concordance Table (click to expand)",
                       "data-toggle" = "collapse",
                       href = "#collapseConc",
                       `aria-expanded` = "true",
                       `aria-controls` = "collapseConc")
              )
            ),
            tags$div(id = "collapseConc", class = "panel-collapse collapse in",
                     role = "tabpanel", `aria-labelledby` = "headingConc",
              tags$div(class = "panel-body", conc_dt)
            )
          )
        )
      )
    } else {
      cat("Concordance table could not be built - check that the AMR data and ",
          "metadata share an isolate-name column and that the phenotype field ",
          "contains recognised antibiotic abbreviations.\n")
    }
  }, error = function(e) {
    message("Error building concordance table: ", e$message)
    cat("Unable to compute phenotype-genotype concordance due to an error: ",
        e$message, "\n")
  })
}
```


```{r amr-snps-section-header, results='asis', echo=FALSE}
if (!is.null(params$sample_data$value$snp_data)) {
  cat("\n------------------------------------------------------------------------\n\n")
  cat("# AMR Single Nucleotide Polymorphisms (SNPs)\n\n")
  cat("> The presence/absence profile of AMR-associated sequence variants or SNPs is shown in the following heatmap and associated table. For more information about the SNPs shown below, please visit the Vibriowatch manual here - <a href=\"https://vibriowatch.readthedocs.io/en/latest/AMR.html\" target=\"_blank\">Vibriowatch/AMR</a>. If isolate number is large (> 50), please use the interactive tools available to zoom in to particular isolates of interest.\n\n")
}
```

```{r interactive-amr-snps, echo=FALSE, message=FALSE, warning=FALSE, fig.width=12, fig.height=10}
if (!is.null(params$sample_data$value$snp_data)) {
  tryCatch({
    snp_data <- params$sample_data$value$snp_data
    name_col <- NULL
    for (pattern in c("NAME", "name", "Genome.Name", "Genome Name", "genome.name")) {
      if (pattern %in% names(snp_data)) { name_col <- pattern; break }
    }
    if (is.null(name_col)) name_col <- names(snp_data)[1]
    snps_clean <- snp_data %>%
      select(all_of(name_col), everything()) %>%
      column_to_rownames(var = name_col)
    snps_numeric <- snps_clean %>%
      mutate_all(~ case_when(
        toupper(.) == "RESISTANCE"  ~ 2,
        toupper(.) == "CONTRIBUTES" ~ 1,
        toupper(.) == "NOT_FOUND"   ~ 0,
        TRUE ~ NA_real_
      )) %>%
      as.matrix()
    present_vals    <- sort(unique(as.vector(snps_numeric[!is.na(snps_numeric)])))
    has_resistance  <- 2 %in% present_vals
    has_contributes <- 1 %in% present_vals
    has_not_found   <- 0 %in% present_vals
    if (has_resistance && has_contributes && has_not_found) {
      hm_colours <- c("#e0e0e0", "#2EF2DC", "#1D1178")
      hm_limits <- c(0, 2)
      override_colour <- NULL
    } else if (has_resistance && has_contributes) {
      hm_colours <- c("#2EF2DC", "#1D1178")
      hm_limits <- c(1, 2)
      override_colour <- NULL
    } else if (has_resistance && has_not_found) {
      hm_colours <- c("#e0e0e0", "#1D1178")
      hm_limits <- c(0, 2)
      override_colour <- NULL
    } else if (has_contributes && has_not_found) {
      hm_colours <- c("#e0e0e0", "#2EF2DC")
      hm_limits <- c(0, 1)
      override_colour <- NULL
    } else if (has_resistance) {
      # single value - zmin==zmax would break plotly, so use the override instead.
      hm_colours <- c("#e0e0e0", "#2EF2DC", "#1D1178")
      hm_limits <- c(0, 2)
      override_colour <- "#1D1178"
    } else if (has_contributes) {
      # same as above.
      hm_colours <- c("#e0e0e0", "#2EF2DC", "#1D1178")
      hm_limits <- c(0, 2)
      override_colour <- "#2EF2DC"
    } else {
      # same as above.
      hm_colours <- c("#e0e0e0", "#2EF2DC", "#1D1178")
      hm_limits <- c(0, 2)
      override_colour <- "#e0e0e0"
    }
    p <- heatmaply(
      snps_numeric,
      xlab = "AMR-Associated SNPs",
      ylab = "Isolates",
      main = "AMR SNP Variant Profile",
      colors = hm_colours,
      limits = hm_limits,
      row_dend_left = FALSE,
      dendrogram = "none",
      showticklabels = c(TRUE, TRUE),
      grid_color = "white",
      hide_colorbar = TRUE,
      plot_width = NULL,
      plot_height = NULL,
      margins = c(100, 50, 50, 120)
    )
    # for single-value datasets, directly override the colorscale on the plotly trace.
    if (!is.null(override_colour)) {
      p$x$data[[1]]$colorscale <- list(c(0, override_colour), c(1, override_colour))
    }
    p$x$layout$annotations <- c(
      p$x$layout$annotations,
      list(
        list(x = 1.02, y = 1.05, xref = "paper", yref = "paper",
             text = "<b>Legend</b>", showarrow = FALSE,
             xanchor = "left", font = list(size = 12)),
        list(x = 1.02, y = 0.95, xref = "paper", yref = "paper",
             text = "■", showarrow = FALSE, xanchor = "left",
             font = list(size = 20, color = "#1D1178")),
        list(x = 1.05, y = 0.95, xref = "paper", yref = "paper",
             text = "Resistance", showarrow = FALSE, xanchor = "left",
             font = list(size = 11)),
        list(x = 1.02, y = 0.88, xref = "paper", yref = "paper",
             text = "■", showarrow = FALSE, xanchor = "left",
             font = list(size = 20, color = "#2EF2DC")),
        list(x = 1.05, y = 0.88, xref = "paper", yref = "paper",
             text = "Contributes", showarrow = FALSE, xanchor = "left",
             font = list(size = 11)),
        list(x = 1.02, y = 0.81, xref = "paper", yref = "paper",
             text = "■", showarrow = FALSE, xanchor = "left",
             font = list(size = 20, color = "#e0e0e0")),
        list(x = 1.05, y = 0.81, xref = "paper", yref = "paper",
             text = "Not found", showarrow = FALSE, xanchor = "left",
             font = list(size = 11))
      )
    )
    p
  }, error = function(e) {
    message("Error in AMR SNPs heatmap creation: ", e$message)
    cat("Unable to create AMR SNPs heatmap due to an error: ", e$message, "\n")
  })
} else {
  cat("No AMR SNPs data available.")
}
```

```{r amr-snp-table, results='asis', echo=FALSE, message=FALSE, warning=FALSE}
# TABLE:
snp_data <- params$sample_data$value$snp_data
if (!is.null(snp_data)) {
  snp_data_dt <- DT::datatable(
    snp_data,
    options = list(pageLength = 10, lengthMenu = list(c(10, 25, 50, 100, -1), c('10', '25', '50', '100', 'All')), scrollX = TRUE),
    caption = 'AMR SNP Table'
  )
  htmltools::browsable(
    htmltools::tagList(
      tags$div(class = "panel panel-default",
        tags$div(class = "panel-heading", role = "tab", id = "headingSNPdata",
          tags$h4(class = "panel-title",
            tags$a("📋 AMR SNP Table (click to expand)",
                   "data-toggle" = "collapse", href = "#collapseSNP", `aria-expanded` = "false", `aria-controls` = "collapseSNP")
          )
        ),
        tags$div(id = "collapseSNP", class = "panel-collapse collapse", role = "tabpanel", `aria-labelledby` = "headingSNPdata",
          tags$div(class = "panel-body", snp_data_dt)
        )
      )
    )
  )
} else {
  cat("No AMR SNP data available to display in table format.")
}
```


```{r amr-genes-section-header, results='asis', echo=FALSE}
if (!is.null(params$sample_data$value$amr_genes)) {
  cat("\n------------------------------------------------------------------------\n\n")
  cat("# AMR genes\n\n")
  cat("> The presence/absence profile of key AMR-associated genes is shown in the following heatmap and associated drop-down table. It is important to note that the list of AMR-associated genes shown here is **non-exhaustive**. Pathogenwatch only displays the genes for which a hit for each gene has been detected in at least one of the analysis isolates. For more information about some of the AMR genes present below, please visit the Vibriowatch manual here - <a href=\"https://vibriowatch.readthedocs.io/en/latest/AMR.html\" target=\"_blank\">Vibriowatch/AMR</a>. If isolate number is large (> 50), please use the interactive tools available to zoom in to particular isolates of interest.\n>\n")
  cat("> **NOTE:** Beware of *catB9*. *catB9* encodes a chloramphenicol acetyltransferase enzyme. Historically, the acquisition of this gene has been observed to render *V. cholerae* resistant to chloramphenicol. However, recent evidence suggests that the presence of this gene alone does NOT confer resistance to chloramphenicol. Studies by Sjölund-Karlsson et al. and Kaas et al. found that their isolates from Haiti and Cameroon (2010) respectively harboured both *catB9* and *floR* (*floR* encodes for co-resistance to both chloramphenicol and florfenicol), but displayed a susceptible phenotypic resistance profile [3][4]. Additionally a study by Siriphap et al. in Thailand in 2017 confirmed these observations [5]. This theory was solidified in F.X. Weill's paper 'Genomic history of the seventh pandemic of cholera in Africa', where it is stated that \"This gene, located in the super integron of *V. cholerae*, was previously found to be a silent chloramphenicol acetyl transferase gene. It should not, therefore, be considered responsible for chloramphenicol resistance when identified in whole-genome sequences of *V. cholerae* El Tor isolates.\" [6] These findings highlight the need for additional antibiotic susceptibility testing in the laboratory for all isolates-of-concern in order to give confidence to genotypic predictions.\n\n")
}
```

```{r interactive-amr-genes, echo=FALSE, message=FALSE, warning=FALSE, fig.width=12, fig.height=10}
if (!is.null(params$sample_data$value$amr_genes)) {
  tryCatch({
    amr_genes <- params$sample_data$value$amr_genes
    name_col <- NULL
    for (pattern in c("NAME", "name", "Genome.Name", "Genome Name", "genome.name")) {
      if (pattern %in% names(amr_genes)) { name_col <- pattern; break }
    }
    if (is.null(name_col)) name_col <- names(amr_genes)[1]
    genes_clean <- amr_genes %>%
      select(all_of(name_col), everything()) %>%
      column_to_rownames(var = name_col)
    genes_numeric <- genes_clean %>%
      mutate_all(~ case_when(
        toupper(.) == "RESISTANCE"  ~ 2,
        toupper(.) == "CONTRIBUTES" ~ 1,
        toupper(.) == "NOT_FOUND"   ~ 0,
        TRUE ~ NA_real_
      )) %>%
      as.matrix()
    present_vals    <- sort(unique(as.vector(genes_numeric[!is.na(genes_numeric)])))
    has_resistance  <- 2 %in% present_vals
    has_contributes <- 1 %in% present_vals
    has_not_found   <- 0 %in% present_vals
    if (has_resistance && has_contributes && has_not_found) {
      hm_colours <- c("#e0e0e0", "#2EF2DC", "#1D1178")
      hm_limits <- c(0, 2)
      override_colour <- NULL
    } else if (has_resistance && has_contributes) {
      hm_colours <- c("#2EF2DC", "#1D1178")
      hm_limits <- c(1, 2)
      override_colour <- NULL
    } else if (has_resistance && has_not_found) {
      hm_colours <- c("#e0e0e0", "#1D1178")
      hm_limits <- c(0, 2)
      override_colour <- NULL
    } else if (has_contributes && has_not_found) {
      hm_colours <- c("#e0e0e0", "#2EF2DC")
      hm_limits <- c(0, 1)
      override_colour <- NULL
    } else if (has_resistance) {
      hm_colours <- c("#e0e0e0", "#2EF2DC", "#1D1178")
      hm_limits <- c(0, 2)
      override_colour <- "#1D1178"
    } else if (has_contributes) {
      hm_colours <- c("#e0e0e0", "#2EF2DC", "#1D1178")
      hm_limits <- c(0, 2)
      override_colour <- "#2EF2DC"
    } else {
      hm_colours <- c("#e0e0e0", "#2EF2DC", "#1D1178")
      hm_limits <- c(0, 2)
      override_colour <- "#e0e0e0"
    }
    p <- heatmaply(
      genes_numeric,
      xlab = "AMR Genes",
      ylab = "Isolates",
      main = "AMR Gene Profile",
      colors = hm_colours,
      limits = hm_limits,
      row_dend_left = FALSE,
      dendrogram = "none",
      showticklabels = c(TRUE, TRUE),
      grid_color = "white",
      hide_colorbar = TRUE,
      plot_width = NULL,
      plot_height = NULL,
      margins = c(100, 50, 50, 120)
    )
    if (!is.null(override_colour)) {
      p$x$data[[1]]$colorscale <- list(c(0, override_colour), c(1, override_colour))
    }
    p$x$layout$annotations <- c(
      p$x$layout$annotations,
      list(
        list(x = 1.02, y = 1.05, xref = "paper", yref = "paper",
             text = "<b>Legend</b>", showarrow = FALSE,
             xanchor = "left", font = list(size = 12)),
        list(x = 1.02, y = 0.95, xref = "paper", yref = "paper",
             text = "■", showarrow = FALSE, xanchor = "left",
             font = list(size = 20, color = "#1D1178")),
        list(x = 1.05, y = 0.95, xref = "paper", yref = "paper",
             text = "Resistance", showarrow = FALSE, xanchor = "left",
             font = list(size = 11)),
        list(x = 1.02, y = 0.88, xref = "paper", yref = "paper",
             text = "■", showarrow = FALSE, xanchor = "left",
             font = list(size = 20, color = "#2EF2DC")),
        list(x = 1.05, y = 0.88, xref = "paper", yref = "paper",
             text = "Contributes", showarrow = FALSE, xanchor = "left",
             font = list(size = 11)),
        list(x = 1.02, y = 0.81, xref = "paper", yref = "paper",
             text = "■", showarrow = FALSE, xanchor = "left",
             font = list(size = 20, color = "#e0e0e0")),
        list(x = 1.05, y = 0.81, xref = "paper", yref = "paper",
             text = "Not found", showarrow = FALSE, xanchor = "left",
             font = list(size = 11))
      )
    )
    p
  }, error = function(e) {
    message("Error in AMR genes heatmap creation: ", e$message)
    cat("Unable to create AMR genes heatmap due to an error: ", e$message, "\n")
  })
} else {
  cat("No AMR genes data available.")
}
```

```{r amr-gene-table, results='asis', echo=FALSE, message=FALSE, warning=FALSE}
# TABLE:
amr_genes <- params$sample_data$value$amr_genes
if (!is.null(amr_genes)) {
  amr_genes_dt <- DT::datatable(
    amr_genes,
    options = list(pageLength = 10, lengthMenu = list(c(10, 25, 50, 100, -1), c('10', '25', '50', '100', 'All')), scrollX = TRUE),
    caption = 'AMR Gene Table'
  )
  htmltools::browsable(
    htmltools::tagList(
      tags$div(class = "panel panel-default",
        tags$div(class = "panel-heading", role = "tab", id = "headingAMRgenedata",
          tags$h4(class = "panel-title",
            tags$a("📋 AMR Gene Table (click to expand)",
                   "data-toggle" = "collapse", href = "#collapseAMRgene", `aria-expanded` = "false", `aria-controls` = "collapseAMRgene")
          )
        ),
        tags$div(id = "collapseAMRgene", class = "panel-collapse collapse", role = "tabpanel", `aria-labelledby` = "headingAMRgenedata",
          tags$div(class = "panel-body", amr_genes_dt)
        )
      )
    )
  )
} else {
  cat("No AMR Gene data available to display in table format.")
}
```

------------------------------------------------------------------------

# Contextual Phylogenetic Tree - Closest Relatives

> This tree was generated by Pathogenwatch. Pathogenwatch generates its .nwk (Newick) tree files using a combination of core genome distance calculations and a neighbor-joining algorithm. First, a core genome alignment is created for the selected genomes. Then, a distance matrix is calculated based on the number of differences normalised by the percentage of core genome matched (this is shown in the score matrix above). Finally, the neighbor-joining algorithm is applied to this distance matrix to construct the tree, which is then midpoint rooted. For more information on how this tree was created, please visit <a href="https://cgps.gitbook.io/pathogenwatch/technical-descriptions-of-analysis-tools/trees-clustering-and-context-search/core-genome-tree" target="_blank">Pathogenwatch/core-genome-tree</a>. 
>
> To generate this tree, one of two methods was chosen. One of the analysis isolates may have been analysed for its core genome clustering via cgMLST. A suitable clustering threshold was selected by clicking on the chart in the single genome report, including enough isolates to incorporate all of the analysis isolates as well as the isolates' closest relatives within the curated Vibriowatch dataset. From here, a collection of genetically similar contextual isolates may have been generated from genome clusters at the chosen threshold. A user may also have chosen the second method and created a custom collection with their own selectively chosen contextual isolates. The resulting tree (.nwk) and metadata table (.csv) for either approach were downloaded from Pathogenwatch for visualisation here. Analysis isolates are presented in yellow tree tips, whereas contextual isolates are presented as blue tips. Branches are coloured per isolation location, and a colour block indicating year of isolation can be seen adjacent to the tree. The scale bar at the base of the tree is based on SNP distance.
>
> It is important to note here that clinical isolates are the recommended option for building this tree. As the 7PET lineage is highly clonal, they have a much smaller SNP distance between themselves and other isolates already present in the database, allowing for more accurate sublineage determination. Environmental isolates that are non-7PET can be highly genetically diverse, and so can obscure the relationships between clinical 7PET isolates in a phylogenetic tree which, in turn, results in 7PET isolates being represented as a single vertical line in the tree.
>
> **⚠️ Interpreting SNP Distances in 7PET Isolates:** The *V. cholerae* 7PET lineage is highly clonal, with isolates recovered from the same outbreak commonly differing by 0-20 SNPs, and isolates separated by a few years of transmission commonly differing by 21-50 SNPs (see SNP distance interpretation guidance below the map). **If your 7PET isolates show median pairwise SNP distances ≥ 104 SNPs despite epidemiological links or temporal/geographic proximity, this may indicate sequencing quality issues rather than true genetic divergence.** Please examine the tree carefully: unusually long branches or inconsistencies between the phylogenetic clustering and epidemiological data may potentially suggest systematic sequencing errors. The 7PET lineage SNP matrix table (shown below) incorporates all isolates predicted to be 7PET lineage (PopPUNK cluster 1) - this may include all isolates within the dataset or else may only include a subset. This table displays the pairwise SNP difference between each of the 7PET isolates within the dataset. 7PET isolates with a SNP difference of ≥ 104 between themselves and another 7PET isolate will be flagged in red for easy identification. The SNP matrix table for all isolates, including 7PET and non-7PET isolates, is shown below the map in the Geographic Distribution & Genetic Relatedness section.

```{r phylo-helper-functions, echo=FALSE}
# helper function to find column names (used by multiple phylo chunks):
find_column <- function(df, possible_names) {
  # convert all to lowercase & remove special characters for comparison.
  df_names_clean <- tolower(gsub("[^a-z0-9]", "", names(df)))
  possible_names_clean <- tolower(gsub("[^a-z0-9]", "", possible_names))
  # first try exact match.
  df_names_lower <- tolower(names(df))
  possible_names_lower <- tolower(possible_names)
  for (name in possible_names_lower) {
    matches <- which(df_names_lower == name)
    if (length(matches) > 0) {
      return(names(df)[matches[1]])
    }
  }
  # then try cleaned match (removes spaces, dots, parentheses, etc).
  for (i in seq_along(possible_names_clean)) {
    matches <- which(df_names_clean == possible_names_clean[i])
    if (length(matches) > 0) {
      return(names(df)[matches[1]])
    }
  }
  # try a partial match.
  for (name in possible_names_lower) {
    matches <- grep(name, df_names_lower, fixed = TRUE)
    if (length(matches) > 0) {
      return(names(df)[matches[1]])
    }
  }
  return(NULL)
}


# helper function to get target isolates:
get_target_isolates <- function(df_metadata) {
  # trying different possible name columns.
  name_col <- find_column(df_metadata, c("name", "NAME", "genome_name", "Genome Name", "isolate", "id"))
  if (!is.null(name_col)) {
    return(df_metadata[[name_col]])
  }
  return(character(0))
}
```

```{r phylo-tree-qc-trimmed-isolates, results='asis', echo=FALSE, message=FALSE, warning=FALSE}
# check here for isolates that were excluded from the phylogenetic tree - this typically happens when users trim environmental or non-7PET isolates to improve tree resolution.
if (!is.null(params$metadata) && !is.null(params$tree_metadata)) {
  tryCatch({
    # get study isolates from both datasets.
    df_metadata_clean <- params$metadata %>% clean_names()
    tree_metadata_clean <- params$tree_metadata %>% clean_names()
    # find name columns in both datasets.
    study_name_col <- find_column(df_metadata_clean, 
                                   c("name", "NAME", "genome_name", "Genome Name", "isolate", "id"))
    tree_name_col <- find_column(tree_metadata_clean, 
                                  c("name", "NAME", "genome_name", "Genome Name", "isolate", "id"))
    if (!is.null(study_name_col) && !is.null(tree_name_col)) {
      # get lists of isolates.
      study_isolates_all <- df_metadata_clean[[study_name_col]]
      tree_isolates <- tree_metadata_clean[[tree_name_col]]
      # find isolates that are in study metadata but NOT in the tree.
      trimmed_isolates <- setdiff(study_isolates_all, tree_isolates)
      if (length(trimmed_isolates) > 0) {
        # get info about the trimmed isolates.
        trimmed_info <- df_metadata_clean %>%
          filter(.data[[study_name_col]] %in% trimmed_isolates)
        # try find additional columns for context.
        source_col <- find_column(trimmed_info, 
                                  c("source", "SOURCE", "Source", "isolation_source", "ISOLATION_SOURCE"))
        location_col <- find_column(trimmed_info, 
                                    c("country", "COUNTRY", "isolation", "ISOLATION", "location", "LOCATION"))
        # try to get typing information, if avail, to identify non-7PET.
        typing_info <- NULL
        if (!is.null(params$sample_data$value$typing)) {
          typing_data <- params$sample_data$value$typing %>% clean_names()
          typing_name_col <- find_column(typing_data, 
                                        c("name", "NAME", "genome_name", "Genome Name", "isolate", "id"))
          if (!is.null(typing_name_col)) {
            typing_info <- typing_data %>%
              filter(.data[[typing_name_col]] %in% trimmed_isolates) %>%
              select(all_of(typing_name_col), 
                     any_of(c("vc", "VC", "Vc", "mlst_st", "MLST_ST")))
          }
        }
        # display the info box.
        cat('<div style="background-color: #fff3cd; border: 2px solid #ffc107; border-radius: 5px; padding: 15px; margin: 15px 0;">\n')
        cat('<h4 style="color: #856404; margin-top: 0;">ℹ️ Tree Composition Note: Excluded Isolates</h4>\n')
        cat('<p><strong>', length(trimmed_isolates), ' isolate(s)</strong> from your analysis dataset ',
            ifelse(length(trimmed_isolates) == 1, 'was', 'were'),
            ' not included in the phylogenetic tree below. ')
        cat('This is typically done to improve phylogenetic resolution when analysing highly clonal lineages such as <em>V. cholerae</em> 7PET.</p>\n')
        # explain the rationale in detail.
        cat('<p><strong>Rationale:</strong> Environmental isolates and non-7PET <em>V. cholerae</em> strains often exhibit substantial genetic diversity, ',
            'differing by hundreds to thousands of SNPs from clinical 7PET isolates. ')
        cat('When included in a phylogenetic tree with 7PET isolates (which typically differ by 0-20 SNPs within outbreaks), ',
            'these divergent genomes can compress the visual representation of fine-scale relationships among 7PET isolates, ',
            'reducing the ability to examine potential transmission chains. ')
        cat('Excluding these divergent isolates from the tree allows for better visualisation and interpretation of the clonal relationships ',
            'among epidemiologically relevant 7PET isolates.</p>\n')
        # listing the excluded isolates.
        cat('<details style="margin-top: 10px;">\n')
        cat('<summary style="cursor: pointer; color: #856404; font-weight: bold;">▶ Click to view excluded isolates</summary>\n')
        cat('<div style="margin-top: 10px; background-color: white; padding: 10px; border-radius: 3px;">\n')
        cat('<table style="width: 100%; border-collapse: collapse;">\n')
        cat('<tr style="background-color: #f8f9fa; border-bottom: 2px solid #dee2e6;">')
        cat('<th style="padding: 8px; text-align: left;">Isolate</th>')
        if (!is.null(source_col)) cat('<th style="padding: 8px; text-align: left;">Source</th>')
        if (!is.null(location_col)) cat('<th style="padding: 8px; text-align: left;">Location</th>')
        if (!is.null(typing_info) && "vc" %in% tolower(names(typing_info))) {
          cat('<th style="padding: 8px; text-align: left;">PopPUNK Cluster</th>')
        }
        cat('</tr>\n')
        for (i in 1:nrow(trimmed_info)) {
          isolate_name <- trimmed_info[[study_name_col]][i]
          cat('<tr style="border-bottom: 1px solid #dee2e6;">')
          cat('<td style="padding: 8px;"><strong>', isolate_name, '</strong></td>')
          if (!is.null(source_col)) {
            source_val <- trimmed_info[[source_col]][i]
            source_val <- ifelse(is.na(source_val) || source_val == "", "Unknown", source_val)
            cat('<td style="padding: 8px;">', source_val, '</td>')
          }
          if (!is.null(location_col)) {
            location_val <- trimmed_info[[location_col]][i]
            location_val <- ifelse(is.na(location_val) || location_val == "", "Unknown", location_val)
            cat('<td style="padding: 8px;">', location_val, '</td>')
          }
          if (!is.null(typing_info)) {
            vc_col_name <- find_column(typing_info, c("vc", "VC", "Vc"))
            if (!is.null(vc_col_name)) {
              typing_row <- typing_info %>% 
                filter(.data[[names(typing_info)[1]]] == isolate_name)
              if (nrow(typing_row) > 0) {
                vc_val <- typing_row[[vc_col_name]][1]
                vc_val <- ifelse(is.na(vc_val) || vc_val == "", "Unknown", vc_val)
                # highlighting non-7PET isolates.
                if (vc_val != "1" && vc_val != "Unknown" && !grepl("^1_", vc_val)) {
                  cat('<td style="padding: 8px;"><span style="color: #d32f2f; font-weight: bold;">VC', 
                      vc_val, ' (non-7PET)</span></td>')
                } else {
                  cat('<td style="padding: 8px;">VC', vc_val, '</td>')
                }
              } else {
                cat('<td style="padding: 8px;">Unknown</td>')
              }
            }
          }
          cat('</tr>\n')
        }
        cat('</table>\n')
        cat('</div>\n')
        cat('</details>\n')
        cat('<p style="margin: 10px 0 0 0; font-size: 0.9em; color: #856404;">')
        cat('<strong>Note:</strong> These isolates remain in your dataset and are included in all other analyses (assembly stats, AMR profiling, typing, etc.). ',
            'They are only excluded from the phylogenetic tree visualisation to enhance interpretability of 7PET lineage relationships.')
        cat('</p>\n')
        cat('</div>\n\n')
        cat('---\n\n')
      } else {
        # NO isolates were trimmed:
        cat('<div style="background-color: #d4edda; border: 2px solid #28a745; border-radius: 5px; padding: 15px; margin: 15px 0;">\n')
        cat('<h4 style="color: #155724; margin-top: 0;">✓ Complete Dataset Representation</h4>\n')
        cat('<p style="margin-bottom: 0;">All isolates from your analysis dataset are included in the phylogenetic tree below. ',
            'No isolates were excluded for tree optimisation.</p>\n')
        cat('</div>\n\n')
        cat('---\n\n')
      }
    } else {
      cat("\n\n> **Tree QC Note:** Unable to compare isolate lists due to missing name columns.\n\n")
    }
  }, error = function(e) {
    cat("\n\n**ERROR in tree QC check:** ", e$message, "\n\n")
  })
} else {
  cat("\n\n> **Tree QC Note:** Missing metadata - cannot perform comparison.\n\n")
}
```


```{r phylo-tree, echo=FALSE, message=FALSE, warning=FALSE, fig.width=9, fig.height=8}
# tree tip-ID handling reworked following the Pathogenwatch update (06/05/2026) - the new Metadata.csv format dropped the separate Genome ID column, so this chunk has to handle BOTH the old & new formats.
tree <- params$tree_data
df_metadata  <- params$metadata %>%
  prepare_metadata_for_report() %>%
  add_parsed_dates()
tree_metadata <- params$tree_metadata %>%
  clean_names()   
tree_metadata <- tree_metadata[, !duplicated(names(tree_metadata))]


# identify the key columns in tree_metadata:
tree_id_col <- find_column(tree_metadata,c("genome_id", "Genome ID", "genome.id"))
tree_name_col <- find_column(tree_metadata, c("genome_name", "Genome Name", "genome.name", "name", "NAME"))


# in the new format theres no separate Genome ID - "name" is the tip label itself. Promote it to serve as the tip ID column so the rest of the tree code works unchanged.
if (is.null(tree_id_col) && !is.null(tree_name_col)) {
  message("No Genome ID column found - using '", tree_name_col, "' as tree tip ID (new Metadata.csv format, v.80+)")
  tree_id_col <- tree_name_col
}


message("tree_id_col   = ", tree_id_col)
message("tree_name_col = ", tree_name_col)


if (is.null(tree_id_col)) {
  cat("Cannot render tree: tree metadata does not contain a name or Genome ID column to match tree tip labels.")
} else {
  # rename the tip ID column to 'tree_tip_id' as the canonical join key throughout.
  tree_metadata <- tree_metadata %>%
    rename(tree_tip_id = !!sym(tree_id_col))
  if (!is.null(tree_name_col) &&
      tree_name_col != tree_id_col &&
      tree_name_col %in% names(tree_metadata) &&
      !"genome_name" %in% names(tree_metadata)) {
    tree_metadata <- tree_metadata %>%
      rename(genome_name = !!sym(tree_name_col))
  }
  if (!"genome_name" %in% names(tree_metadata)) {
    tree_metadata <- tree_metadata %>%
      mutate(genome_name = tree_tip_id)
  }
  # identify study isolates (target_isolates):
  # df_metadata$name matches tree_metadata$genome_name .
  study_names    <- get_target_isolates(df_metadata) 
  name_to_tip_id <- setNames(tree_metadata$tree_tip_id, tree_metadata$genome_name)
  # Map study names -> Genome IDs (what the tree actually uses as tip labels).
  target_isolates <- unique(na.omit(name_to_tip_id[study_names]))
  message("Study isolates found in tree_metadata: ", length(target_isolates)," of ", length(study_names))
  # enrich tree_metadata with study isolate data:
  # location: carry the study isolates country/isolation value into tree_metadata.
  location_col_study <- find_column(df_metadata, c("country", "COUNTRY", "isolation", "ISOLATION"))
  location_col_tree  <- find_column(tree_metadata, c("isolation", "country", "location"))
  if (!is.null(location_col_study) && !is.null(location_col_tree) &&
      length(target_isolates) > 0) {
    # build lookup: Genome ID -> location value from private metadata.
    study_loc_lookup <- setNames(
      df_metadata[[location_col_study]][match(study_names, study_names)],
      target_isolates
    )
    # more carefully: match study_names to their tip IDs then to location values.
    study_loc_lookup <- setNames(
      df_metadata[[location_col_study]],
      name_to_tip_id[study_names]
    )
    tree_metadata <- tree_metadata %>%
      mutate(
        !!location_col_tree := case_when(
          tree_tip_id %in% target_isolates &
            !is.na(study_loc_lookup[tree_tip_id]) ~ as.character(study_loc_lookup[tree_tip_id]),
          TRUE ~ as.character(.data[[location_col_tree]])
        )
      )
  }
  # standardise location column to 'isolation'.
  if (!is.null(location_col_tree) && location_col_tree != "isolation") {
    tree_metadata <- tree_metadata %>%
      rename(isolation = !!sym(location_col_tree))
  } else if (is.null(location_col_tree)) {
    tree_metadata$isolation <- "Unknown"
  }
  # dates: carry parsed dates from study metadata into tree_metadata.
  date_col_study <- find_column(df_metadata, c("date", "DATE", "Date", "year", "YEAR", "collection_date", "COLLECTION_DATE"))
  if (!is.null(date_col_study)) {
    df_metadata <- add_parsed_dates(df_metadata, date_col_study)
  } else {
    df_metadata$parsed_date <- as.Date(NA)
  }
  tree_date_col <- find_column(tree_metadata, c("DATE", "date", "Date", "DATE.1", "date.1", "collection_date", "year", "YEAR", "metadata_time_location_year"))
  if (!is.null(tree_date_col)) {
    tree_metadata <- add_parsed_dates(tree_metadata, tree_date_col)
  } else {
    tree_metadata$parsed_date <- as.Date(NA)
  }
  # overwrite dates for study isolates with values from private metadata.
  if (length(target_isolates) > 0 && "parsed_date" %in% names(df_metadata)) {
    study_date_lookup <- setNames(df_metadata$parsed_date, name_to_tip_id[study_names])
    tree_metadata <- tree_metadata %>%
      mutate(
        parsed_date = case_when(
          tree_tip_id %in% target_isolates &
            !is.na(study_date_lookup[tree_tip_id]) ~ study_date_lookup[tree_tip_id],
          TRUE ~ parsed_date
        )
      )
  }
  # collapse parsed_date to year string for the colour block annotation.
  tree_metadata <- tree_metadata %>%
    mutate(date = if_else(!is.na(parsed_date), format(parsed_date, "%Y"), "Unknown"))
  # source / detailed source.
  source_col_study <- find_sample_source_column(df_metadata)
  if (!is.null(source_col_study) && length(target_isolates) > 0) {
    study_src_lookup <- setNames(df_metadata[[source_col_study]], name_to_tip_id[study_names])
    if (!"source_detailed" %in% names(tree_metadata)) {
      tree_metadata$source_detailed <- NA_character_
    }
    tree_metadata <- tree_metadata %>%
      mutate(
        source_detailed = case_when(
          tree_tip_id %in% target_isolates &
            !is.na(study_src_lookup[tree_tip_id]) ~ study_src_lookup[tree_tip_id],
          TRUE ~ source_detailed
        )
      )
  }
  # tooltip columns present in tree_metadata itself.
  # the 2 study-only panel fields each live in their own column, read directly by the tooltip below rather than through
  # find_column() - whose substring fallback resolved Source to LibrarySource ("GENOMIC"), & the AMR phenotype to the
  # contextual Metadata.csv's own amr phenotype column, which is empty for every study isolate.
  if (!"source_detailed" %in% names(tree_metadata))     tree_metadata$source_detailed     <- NA_character_
  if (!"amr_phenotype_study" %in% names(tree_metadata)) tree_metadata$amr_phenotype_study <- NA_character_
  # AMR phenotype for the study isolates, carried over from the private metadata the same way the date & source are.
  amr_col_study <- find_amr_phenotype_column(df_metadata)
  if (!is.null(amr_col_study) && length(target_isolates) > 0) {
    study_amr_lookup <- setNames(as.character(df_metadata[[amr_col_study]]), name_to_tip_id[study_names])
    tree_metadata <- tree_metadata %>%
      mutate(
        amr_phenotype_study = case_when(
          tree_tip_id %in% target_isolates &
            !is.na(study_amr_lookup[tree_tip_id]) ~ study_amr_lookup[tree_tip_id],
          TRUE ~ amr_phenotype_study
        )
      )
  }
  # PopPUNK lineage + Geno7PET sublineage for the tooltip:
  # here we start from whatever the contextual Metadata.csv carried, then overwrite for the study isolates from the uploaded typing file.
  tree_metadata$poppunk_lineage_display     <- "Not available"
  tree_metadata$geno7pet_sublineage_display <- "Not available"
  tree_vc_col  <- find_poppunk_lineage_column(tree_metadata)
  tree_sub_col <- find_geno7pet_sublineage_column(tree_metadata)
  if (!is.null(tree_vc_col)) {
    tree_metadata$poppunk_lineage_display <- poppunk_lineage_label(tree_metadata[[tree_vc_col]])
  }
  if (!is.null(tree_sub_col)) {
    # gated on the isolates own PopPUNK cluster - Geno7PET only applies inside 7PET, so a non-VC1 tip reads "Not applicable (non-7PET)".
    tree_metadata$geno7pet_sublineage_display <- geno7pet_sublineage_label(
      tree_metadata[[tree_sub_col]],
      if (!is.null(tree_vc_col)) tree_metadata[[tree_vc_col]] else NULL
    )
  }
  study_lineage_calls <- lineage_calls_for_isolates(tree_metadata$genome_name,
                                                    params$sample_data$value$typing)
  has_study_vc <- study_lineage_calls$poppunk_lineage != "Not available"
  tree_metadata$poppunk_lineage_display[has_study_vc] <- study_lineage_calls$poppunk_lineage[has_study_vc]
  has_study_sub <- study_lineage_calls$geno7pet_sublineage != "Not available"
  tree_metadata$geno7pet_sublineage_display[has_study_sub] <- study_lineage_calls$geno7pet_sublineage[has_study_sub]
  message("Tree tooltips: PopPUNK lineage resolved for ", sum(tree_metadata$poppunk_lineage_display != "Not available"),
          " tips, Geno7PET sublineage for ", sum(tree_metadata$geno7pet_sublineage_display != "Not available"), " tips")
  # deduplicate and prune the tree:
  tree_metadata <- tree_metadata %>%
    mutate(non_na_count = rowSums(!is.na(.))) %>%
    group_by(tree_tip_id) %>%
    slice_max(order_by = non_na_count, n = 1, with_ties = FALSE) %>%
    ungroup() %>%
    select(-non_na_count) %>%
    as.data.frame()  
  # drop the tree tips that have no matching row in tree_metadata.
  tips_to_drop <- setdiff(tree$tip.label, tree_metadata$tree_tip_id)
  if (length(tips_to_drop) > 0) {
    message("Dropping ", length(tips_to_drop), " tips with no metadata entry")
    tree <- drop.tip(tree, tips_to_drop)
  }
  if (is.null(tree) || length(tree$tip.label) == 0) {
    cat("No tree tips remain after matching against metadata - cannot render tree.")
  } else {
    # ensure required columns exist before the plotting code references them.
    if (!"isolation" %in% names(tree_metadata)) tree_metadata$isolation <- "Unknown"
    if (!"date"      %in% names(tree_metadata)) tree_metadata$date      <- "Unknown"
    # build plot data:
    tree_metadata <- tree_metadata %>%
      rename(label = tree_tip_id) %>%
      mutate(
        highlight = if_else(label %in% target_isolates, "Study Isolate", "Contextual Isolate"),
        display_name = if_else(
          "genome_name" %in% names(.) &
            !is.na(.data[["genome_name"]]) &
            .data[["genome_name"]] != "",
          .data[["genome_name"]],
          label
        ),
        # a study isolate gets the full annotation; a contextual isolate gets only what the contextual Metadata.csv
        # actually holds for it - name, location & year. an empty field is left out rather than printed as NA.
        tooltip = if_else(
          label %in% target_isolates,
          paste0(
            "Isolate: ",  display_name, "<br>",
            "Location: ", .or_unknown(isolation), "<br>",
            "Year: ",     .or_unknown(date), "<br>",
            "PopPUNK lineage: ", poppunk_lineage_display, "<br>",
            "Geno7PET sublineage: ", geno7pet_sublineage_display,
            if_else(is.na(source_detailed) | trimws(source_detailed) == "", "",
                    paste0("<br>Source: ", source_detailed)),
            if_else(is.na(amr_phenotype_study) | trimws(amr_phenotype_study) == "", "",
                    paste0("<br>AMR phenotype: ", amr_phenotype_study))
          ),
          paste0(
            "Isolate: ",  display_name, "<br>",
            "Location: ", .or_unknown(isolation), "<br>",
            "Year: ",     .or_unknown(date)
          )
        ),
        date      = as.factor(ifelse(is.na(date)      | date      == "", "Unknown", date)),
        isolation = as.factor(ifelse(is.na(isolation) | isolation == "", "Unknown", isolation))
      )
    # Join isolation values onto every node (tips + internal) for branch colouring.
    tree_tbl <- as_tibble(tree) %>%
      left_join(tree_metadata %>% select(label, isolation), by = "label")
    # Propagate isolation up the tree by majority-vote.
    for (nd in rev(tree_tbl$node)) {
      if (is.na(tree_tbl$isolation[tree_tbl$node == nd])) {
        children      <- tree_tbl$node[tree_tbl$parent == nd]
        child_isos    <- tree_tbl$isolation[tree_tbl$node %in% children]
        child_isos    <- child_isos[!is.na(child_isos)]
        if (length(child_isos) > 0) {
          iso_counts  <- table(child_isos)
          majority    <- names(which.max(iso_counts))
          tree_tbl$isolation[tree_tbl$node == nd] <- majority
        }
      }
    }
    # render:
    tree_metadata_plot <- tree_metadata %>%
      select(label, any_of(c("highlight", "display_name", "isolation", "date", "parsed_date", "tooltip", "source_detailed", "amr_phenotype"))) %>%
      as.data.frame()
    tree_plot <- ggtree(tree, layout = "rectangular") %<+% tree_metadata_plot
    # bring the propagated isolation values onto every node (tips + internals) so the branches can be coloured by majority-vote ancestry.
    branch_df <- tree_tbl %>%
      select(node, branch_isolation = isolation) %>%
      as.data.frame()
    tree_plot <- tree_plot %<+% branch_df
    unique_isolations <- unique(na.omit(tree_plot$data$branch_isolation))
    country_palette <- if (length(unique_isolations) > 0) {
      setNames(colorRampPalette(brewer.pal(min(8, length(unique_isolations)), "Set3"))(length(unique_isolations)),unique_isolations)
    } else {
      c("Unknown" = "grey")
    }
    tip_points <- tree_plot$data %>%
      filter(isTip) %>%
      mutate(
        tooltip = tree_metadata_plot$tooltip[match(label, tree_metadata_plot$label)],
        data_id = label
      )
    p <- tree_plot +
      geom_tree(aes(color = branch_isolation)) +
      scale_color_manual(values = country_palette, name = "Isolation Location")
    p <- p + new_scale_color()
    p <- p + ggiraph::geom_point_interactive(
      data = tip_points,
      aes(x = x, y = y, color = highlight, tooltip = tooltip, data_id = data_id),
      size = 1
    ) +
      scale_color_manual(
        values = c("Study Isolate" = "#eaff00", "Contextual Isolate" = "#036B99"),
        name = "Isolate Type"
      )
    # year annotation block.
    if ("date" %in% names(tree_metadata_plot) &&
        any(tree_metadata_plot$date != "Unknown" & !is.na(tree_metadata_plot$date))) {
      anno_date   <- tree_metadata_plot %>%
        select(label, date) %>%
        column_to_rownames("label")
      unique_dates <- unique(na.omit(anno_date$date))
      unique_dates <- unique_dates[unique_dates != "Unknown"]
      if (length(unique_dates) > 1) {
        year_palette <- setNames(colorRampPalette(brewer.pal(min(8, length(unique_dates)), "Set2"))(length(unique_dates)), unique_dates)
        p <- gheatmap(p, anno_date, offset = 2.5, width = 0.2,
                      colnames_position = "top", colnames_angle = 90,
                      font.size = 2.5, hjust = 0)
        attr(p, "mapping") <- ggplot2::aes()        
        p <- p + scale_fill_manual(
            values = year_palette, name = "Year",
            guide  = guide_legend(ncol = 4, title.position = "top",
                                  keysize = 0.8,
                                  override.aes = list(size = 2))
          )
      } 
    }
    p <- p + theme_tree2() +
      theme(
        legend.position  = "right",
        legend.title     = element_text(size = 9),
        legend.text      = element_text(size = 8),
        legend.key.size  = unit(0.5, "lines"),
        legend.box       = "vertical",
        legend.margin    = margin(0, 0, 0, 0),
        legend.spacing   = unit(0.25, "cm")
      )
    girafe(ggobj = p,
           font_set = girafe_font_set(),
           options = list(
             opts_zoom(max = 5),
             opts_hover(css = "fill:orange;r:4pt;"),
             opts_tooltip(opacity = 0.9)
           ))
  }
}
```

```{r sevenPET-snp-matrix, results='asis', echo=FALSE, message=FALSE, warning=FALSE}
# 7PET-specific SNP distance matrix:
if (!is.null(params$sample_data$value$snp_matrix) && !is.null(params$sample_data$value$typing)) {
  # load in data.
  snp_matrix <- params$sample_data$value$snp_matrix
  df_typing <- params$sample_data$value$typing %>% clean_names()
  # find the VC column (PopPUNK cluster).
  vc_col_name <- NULL
  possible_vc_names <- c("vc", "VC", "Vc", "vC")
  for (col_name in possible_vc_names) {
    if (col_name %in% names(df_typing)) {
      vc_col_name <- col_name
      break
    }
  }
  if (!is.null(vc_col_name)) {
    # identify all 7PET isolates - these have VC = "1" or contain "1" in merged clusters like "1_983".
    pet_isolates <- df_typing %>%
      filter(!is.na(.data[[vc_col_name]])) %>%
      filter(
        .data[[vc_col_name]] == "1" | 
        .data[[vc_col_name]] == "VC1" |
        grepl("^1_", as.character(.data[[vc_col_name]]))
      )
    # get isolate names
    name_col <- NULL
    possible_name_cols <- c("name", "NAME", "genome_name", "Genome Name", "genome.name", "isolate", "id")
    for (col in possible_name_cols) {
      if (col %in% names(pet_isolates)) {
        name_col <- col
        break
      }
    }
    if (!is.null(name_col) && nrow(pet_isolates) > 0) {
      pet_names <- pet_isolates[[name_col]]
      if (is.data.frame(snp_matrix) && ncol(snp_matrix) > 1) {
        # first column is usually isolate names.
        isolate_col <- names(snp_matrix)[1]
        # filter the SNP matrix to only include 7PET isolates.
        pet_snp_matrix <- snp_matrix %>%
          filter(.data[[isolate_col]] %in% pet_names) %>%
          select(all_of(isolate_col), any_of(pet_names))
          # ensure rows & columns are in same order so diagonal shows 0s.
        row_order <- pet_snp_matrix[[isolate_col]]
        col_order <- c(isolate_col, row_order)
        col_order <- col_order[col_order %in% names(pet_snp_matrix)]
        pet_snp_matrix <- pet_snp_matrix %>% select(all_of(col_order))
        if (nrow(pet_snp_matrix) > 0 && ncol(pet_snp_matrix) > 1) {
          # display table w/ warning box if any high SNP distances are detected.
          high_snp_count <- sum(as.matrix(pet_snp_matrix[, -1]) >= 104, na.rm = TRUE) / 2  # divide by 2 because matrix is symmetric!
          if (high_snp_count > 0) {
            cat('<div style="background-color: #fff3cd; border: 2px solid #ffeaa7; border-radius: 5px; padding: 15px; margin: 15px 0;">')
            cat('<h4 style="color: #856404; margin-top: 0;">⚠️ 7PET Isolate Quality Alert</h4>')
            cat('<p><strong>High SNP distances detected between 7PET isolates.</strong></p>')
            cat('<p>The 7PET lineage is highly clonal. ')
            cat('<strong style="color: #d32f2f;">Pairwise distances ≥104 SNPs (shown in red below)</strong> between 7PET isolates may indicate sequencing quality issues rather than true genetic divergence.</p>')
            cat('<p style="margin-bottom: 0;"><strong>Recommendation:</strong> Review assembly quality for flagged isolates. Consider validating findings through independent methods/workflows before drawing conclusions about transmission relationships.</p>')
            cat('</div>')
          } else {
            cat('<div style="background-color: #d4edda; border: 2px solid #c3e6cb; border-radius: 5px; padding: 15px; margin: 15px 0;">')
            cat('<h4 style="color: #155724; margin-top: 0;">✓ 7PET SNP Distances Within Expected Range</h4>')
            cat('<p style="margin-bottom: 0;">All pairwise SNP distances between suspected 7PET isolates within this dataset (either PopPUNK cluster 1, or merged PopPUNK cluster containing 1_) are <104, consistent with expected clonal diversity for this lineage.</p>')
            cat('</div>')
          }
          # add legend before the table.
          cat('<p style="margin-bottom: 10px;"><strong>Legend:</strong> SNP distances <span style="color: #8b0000; font-weight: bold; background-color: #ffcccc; padding: 2px 6px; border-radius: 3px;">≥104 are flagged in red</span> as they may indicate sequencing quality issues in this highly clonal lineage.</p>')
          # create datatable for high SNP distances.
          pet_snp_dt <- DT::datatable(
            pet_snp_matrix,
            options = list(
              pageLength = 10, 
              scrollX = TRUE,
              autoWidth = FALSE
            ),
            caption = '7PET Lineage SNP Distance Matrix - Quality Control'
          ) %>%
            DT::formatStyle(
              columns = names(pet_snp_matrix)[-1],  
              valueColumns = names(pet_snp_matrix)[-1],
              backgroundColor = DT::styleInterval(
                cuts = c(103.999), 
                values = c('white', '#ffcccc')   
              ),
              color = DT::styleInterval(
                cuts = c(103.999),
                values = c('black', '#8b0000') 
              ),
              fontWeight = DT::styleInterval(
                cuts = c(103.999),
                values = c('normal', 'bold')  
              )
            )
          # display the table.
          pet_snp_dt
        } else {
          cat("7PET isolates identified, but insufficient SNP matrix data available for pairwise distance analysis.")
        }
      } else {
        cat("SNP matrix format not recognised for 7PET filtering.")
      }
    } else {
      cat("No 7PET isolates identified in this dataset based on PopPUNK cluster analysis.")
    }
  } else {
    cat("PopPUNK cluster (VC) column not found in typing data - cannot identify 7PET isolates.")
  }
} else {
  if (is.null(params$sample_data$value$snp_matrix)) {
    cat("No SNP Matrix data available for 7PET-specific analysis.")
  } else if (is.null(params$sample_data$value$typing)) {
    cat("No typing data available to identify 7PET isolates.")
  }
}
```

```{r tree_table, results='asis', echo=FALSE, message=FALSE, warning=FALSE}
# print Datatable:
if (!is.null(tree_metadata)) {
  tree_dt <- DT::datatable(
    head(tree_metadata, 500),
    options = list(pageLength = 10, lengthMenu = list(c(10, 25, 50, 100, -1), c('10', '25', '50', '100', 'All')), scrollX = TRUE),
    caption = 'Contextual Tree Metadata Table'
  )
  # show table. 
  tree_dt
} else {
  cat("No tree metadata available to display in table format.")
}
```

------------------------------------------------------------------------

# Geographic Distribution & Genetic Relatedness

> This interactive map visualises the geographic distribution of isolates alongside their pairwise genetic relatedness (toggle on/off), based on SNP distances. Each point represents a sequenced isolate, coloured by its frontline antimicrobial resistance (AMR) score (full description below). Dashed lines connect pairs of isolates that are deemed closely-related (SNP distance ≤ 20), with line colour intensity reflecting the degree of similarity - darker coloured lines indicate closer relationships whereas lighter coloured lines indicate more distant relationships. Pathogenwatch creates SNP difference matrices by first defining a species-specific core genome using curated gene libraries, then identifying these core genes in each isolate using BLAST searches. The system compares variant positions from all pairs of core gene sets between assemblies, counting SNPs to generate a downloadable pairwise difference matrix that is normalised by the relative proportion of the core present. For more information on how the SNP distances were calculated, please refer to the following documentation: <a href="https://cgps.gitbook.io/pathogenwatch/technical-descriptions-of-analysis-tools/trees-clustering-and-context-search/core-genome-tree" target="_blank">Pathogenwatch/core-genome-tree</a>. 
>
> **AMR classification on this map:** isolates are coloured by the **Frontline AMR Score**, an objective 0-3 value calculated solely from predicted resistance to the 3 GTFCC frontline antibiotics (doxycycline, azithromycin, ciprofloxacin), from the uploaded Antibiotics.csv data - this is a genomic report card, so the map does not use laboratory-observed phenotype data, or any other antibiotic, for this score, even where phenotype data has been supplied in the private metadata. Any phenotype data provided is instead compared against these genomic predictions in the separate phenotype-genotype concordance section, so you can check whether your laboratory results agree with Pathogenwatch's genomic predictions.
>
> Please refer to the AMR heatmap for predicted AMR information and the AMR resistance criteria described below the map. Additionally, isolates with identical geocoordinates have had jittering applied to separate overlapping points.
>
> **Interpretation of SNP distances in *V. cholerae* 7PET outbreak isolates:** The *V. cholerae* 7PET lineage evolves clonally with an estimated molecular clock. Numerous studies have estimated the substitution rate to be approximately 5.7-8.3 x 10^-7 substitutions per site per year, corresponding to an accumulation of roughly 1–4 SNPs per core genome per year [6-8].
>
> Interpretation of pairwise SNP distances between isolates may provide insight into the likely timing of divergence between them. Pairs of isolates differing by 0–2 SNPs may be suggestive of recent transmission. Distances of 3–5 SNPs could be suggestive of transmission within approximately one year. Distances of 6–10 SNPs may represent older transmission events. Distances of 11–20 SNPs may be consistent with divergence over several years. Distances of 21–50 SNPs may reflect divergence over a longer period, or separate introductions of related strains. Distances greater than 50 SNPs may reflect distinct sub-lineages or unrelated introductions [6-8]. These ranges describe what a given genetic distance may be consistent with; they cannot on their own establish whether two isolates are epidemiologically linked, which requires case and exposure data.
>
> These thresholds should be viewed as guidelines rather than strict cutoffs, as natural variation, recombination, and sequencing noise may affect SNP distances. In this analysis, these benchmarks are used to contextualise observed genomic relationships and support epidemiological interpretations.
>
> **Important Viewing Instructions:** Multiple isolates from the same geographic location may appear as overlapping or closely clustered points on the map. **Please use the zoom controls (+/-) to zoom in sufficiently on each cluster until all individual isolate markers are clearly visible and distinguishable.** This is particularly important for densely sampled locations where numerous isolates may be present at similar coordinates.


```{r geo-map, echo=FALSE, message=FALSE, warning=FALSE, fig.width=12, fig.height=10}
# premapping data prep.
if (!is.null(params$sample_data$value$snp_matrix) && 
    !is.null(df_metadata) && 
    all(c("longitude", "latitude") %in% names(df_metadata))) {
  tryCatch({
    snp_matrix <- params$sample_data$value$snp_matrix
    # handle different SNP matrix formats - need to preserve the actual isolate names.
    if (is.data.frame(snp_matrix) && ncol(snp_matrix) > 1) {
      # grab the row names before we do anything else - these are our isolate IDs.
      row_names <- if (!is.null(rownames(snp_matrix)) && rownames(snp_matrix)[1] != "1") {
        rownames(snp_matrix)
      } else {
        # if row names aren't set, use the first column values again.
        snp_matrix[[1]]
      }
      # now convert to a matrix, dropping the ID column (if it exists).
      snp_matrix <- as.matrix(snp_matrix[, -1])
      # set both row & column names to match our isolate IDs.
      rownames(snp_matrix) <- row_names
      colnames(snp_matrix) <- row_names
    }
    # resolve AMR resistance - genotype (predicted) only. Phenotype data is compared separately in the concordance section.
    df_metadata <- resolve_amr_resistance(df_metadata)
    message("Distinct AMR_RESISTANCE_SCORE values: ", paste(unique(df_metadata$AMR_RESISTANCE_SCORE), collapse=", "))
    # adding small random offsets to points that share the same coordinates - JITTERING - this prevents them from stacking on top of each other on the map.
    df_metadata_jittered <- df_metadata %>%
      group_by(latitude, longitude) %>%
      mutate(
        count_at_location = n(),
        position_in_group = row_number() - 1
      ) %>%
      ungroup() %>%
      mutate(
        # only jitter if multiple isolates are at the same spot.
        latitude_adj = ifelse(count_at_location > 1,
                             latitude + runif(n(), -0.003, 0.003),
                             latitude),
        longitude_adj = ifelse(count_at_location > 1,
                              longitude + runif(n(), -0.003, 0.003),
                              longitude)
      )
    # create a source_display column:
    source_display_col <- NULL
    for (candidate in c("source_detailed", "SOURCE (DETAILED)", "source_detailed",
                        "SOURCE", "source", "Sample source", "Sample Source",
                        "isolation_source", "ISOLATION_SOURCE")) {
      if (candidate %in% names(df_metadata_jittered) &&
          !all(is.na(df_metadata_jittered[[candidate]]))) {
        source_display_col <- candidate
        break
      }
    }
    df_metadata_jittered$source_display <- if (!is.null(source_display_col)) {
      df_metadata_jittered[[source_display_col]]
    } else {
      NA_character_
    }
    # figure out which column contains our isolate names - need to check BOTH lowercase & uppercase versions for this.
    if ("name" %in% names(df_metadata_jittered)) {
      name_col <- "name"
    } else if ("NAME" %in% names(df_metadata_jittered)) {
      name_col <- "NAME"
    } else {
      stop("Critical error: Neither 'name' nor 'NAME' column found in metadata. Cannot link isolates to SNP data.")
    }
    message("Using '", name_col, "' column for isolate identification")
    # PopPUNK lineage + Geno7PET sublineage for the marker popups, via the same utils.R helper the tree tooltips use.
    map_lineage_calls <- lineage_calls_for_isolates(df_metadata_jittered[[name_col]],
                                                    params$sample_data$value$typing)
    df_metadata_jittered$poppunk_lineage_display     <- map_lineage_calls$poppunk_lineage
    df_metadata_jittered$geno7pet_sublineage_display <- map_lineage_calls$geno7pet_sublineage
    # convert SNP matrix to long format & filter to only close relationships (≤20 SNPs).
    snp_long_filtered <- as.data.frame(snp_matrix) %>%
      rownames_to_column("Isolate1") %>%
      pivot_longer(-Isolate1, names_to = "Isolate2", values_to = "SNP_Distance") %>%
      filter(Isolate1 != Isolate2, SNP_Distance <= 20)
    # remove duplicate pairs (e.g., keep only A-B, not both A-B and B-A).
    snp_long_filtered <- snp_long_filtered %>%
      rowwise() %>%
      mutate(pair_id = paste(sort(c(Isolate1, Isolate2)), collapse = "_")) %>%
      ungroup() %>%
      distinct(pair_id, .keep_all = TRUE) %>%
      select(-pair_id)
    message("Found ", nrow(snp_long_filtered), " SNP pairs with distance ≤20")
    # quick debugging check - making sure SNP names match metadata names here.
    snp_names_sample <- head(unique(c(snp_long_filtered$Isolate1, snp_long_filtered$Isolate2)), 3)
    metadata_names_sample <- head(df_metadata_jittered[[name_col]], 3)
    message("Sample SNP isolate names: ", paste(snp_names_sample, collapse=", "))
    message("Sample metadata names: ", paste(metadata_names_sample, collapse=", "))
    # join SNP pairs with metadata to get coordinates for each isolate - this is where things can often fail if names dont match exactly!
    edges_filtered <- snp_long_filtered %>%
      left_join(df_metadata_jittered, by = c("Isolate1" = name_col)) %>%
      rename(lat1 = latitude_adj, lon1 = longitude_adj) %>%
      left_join(df_metadata_jittered, by = c("Isolate2" = name_col)) %>%
      rename(lat2 = latitude_adj, lon2 = longitude_adj) %>%
      filter(!is.na(lat1) & !is.na(lat2))
    # print message to console.
    message("Successfully created ", nrow(edges_filtered), " edges with coordinates")
    # if we have SNP pairs but no edges, the join failed.
    if (nrow(snp_long_filtered) > 0 && nrow(edges_filtered) == 0) {
      warning("SNP pairs exist but NO edges were created! This means isolate names in the SNP matrix don't match names in metadata.")
      warning("Check for: extra spaces, different capitalisation, or different naming formats")
    }
    # set our maximum SNP distance threshold to 20.
    max_snp_distance <- 20
    # colour palette for the transmission links (darker = closer relationship) - picking inferno here but can be changed to whatever suits.
    pal_snp <- colorNumeric("inferno", domain = c(0, 20), reverse = FALSE)
    # per-isolate AMR provenance for the legend, as set by resolve_amr_resistance().
    risk_source <- case_when(
      all(df_metadata_jittered$AMR_RESISTANCE_SOURCE == "OBSERVED", na.rm = TRUE) ~ "based on observed (phenotype) data",
      all(df_metadata_jittered$AMR_RESISTANCE_SOURCE == "PREDICTED", na.rm = TRUE) ~ "based on genotypic predictions",
      TRUE ~ "based on observed and/or predicted data"
    )
    # start building our map.
    map <- leaflet(df_metadata_jittered) %>%
      addProviderTiles(providers$OpenStreetMap.HOT)
    # add the SNP distance lines as ONE vectorised addPolylines() call rather than one call per edge - multiple lines are split out of a
    # single call by putting an NA between each edge's two points. Leaflet still makes a separate layer per edge with its own layerId,
    # colour and popup; only the JSON encoding changes, which is what keeps the file size down on datasets with many links.
    if (nrow(edges_filtered) > 0) {
      link_base_width <- ifelse(nrow(edges_filtered) > 100, 2, 3)
      link_hover_width <- link_base_width + 2
      message("Number of SNP links: ", nrow(edges_filtered), " - Using base width: ", link_base_width)
      # round to 5 dp (~1 m) before encoding - leaflet would otherwise write full float64 precision for already-jittered coordinates,
      # which on a dense dataset costs ~0.5 MB at a resolution no reader can perceive.
      snp_link_lng <- round(as.vector(rbind(edges_filtered$lon1, edges_filtered$lon2, NA)), 5)
      snp_link_lat <- round(as.vector(rbind(edges_filtered$lat1, edges_filtered$lat2, NA)), 5)
      snp_link_relationship <- case_when(
        edges_filtered$SNP_Distance <= 2 ~ "Very closely related",
        edges_filtered$SNP_Distance <= 5 ~ "Closely related",
        edges_filtered$SNP_Distance <= 15 ~ "Related",
        edges_filtered$SNP_Distance <= 30 ~ "Distantly related",
        TRUE ~ "Distant"
      )
      map <- map %>% addPolylines(
        lng = snp_link_lng,
        lat = snp_link_lat,
        color = pal_snp(edges_filtered$SNP_Distance),
        weight = link_base_width,
        opacity = 0.6,
        dashArray = "3",
        group = "SNP Links",
        layerId = paste0("snp_link_", seq_len(nrow(edges_filtered))),
        popup = paste0(
          "<strong>SNP Link</strong><br>",
          "<strong>Isolate 1:</strong> ", edges_filtered$Isolate1, "<br>",
          "<strong>Isolate 2:</strong> ", edges_filtered$Isolate2, "<br>",
          "<strong>SNP Distance:</strong> ", edges_filtered$SNP_Distance, "<br>",
          "<strong>Relationship:</strong> ", snp_link_relationship
        )
      )
    } else {
      message("No SNP links to display on map")
    }
    # popup text for the Frontline AMR Score. AMR_RESISTANCE_LABEL already carries the "X/3" and the per-antibiotic breakdown, so strip
    # its "Frontline AMR Score: " lead-in and let the popup supply its own bold heading.
    amr_popup_text <- ifelse(
      is.na(df_metadata_jittered$AMR_RESISTANCE_SCORE),
      "Not available (no AMR genotype data)",
      sub("^Frontline AMR Score: ", "", df_metadata_jittered$AMR_RESISTANCE_LABEL)
    )
    # adding markers for each isolate location WITH UNIQUE IDs.
    map <- map %>%
      addCircleMarkers(
        lng = ~longitude_adj,
        lat = ~latitude_adj,
        layerId = ~df_metadata_jittered[[name_col]],
        popup = ~paste0(
          "<strong>Isolate:</strong> ", df_metadata_jittered[[name_col]], "<br>",
          "<strong>Date:</strong> ", df_metadata_jittered$date, "<br>",
          "<strong>PopPUNK lineage:</strong> ", df_metadata_jittered$poppunk_lineage_display, "<br>",
          "<strong>Geno7PET sublineage:</strong> ", df_metadata_jittered$geno7pet_sublineage_display, "<br>",
          "<strong>Frontline AMR Score:</strong> ", amr_popup_text, "<br>",
          "<strong>Source:</strong> ", df_metadata_jittered$source_display
        ),
        color = ~amr_resistance_colour(AMR_RESISTANCE_SCORE),
        radius = 5,
        fillOpacity = 0.8,
        group = "Isolates"
      )
    # adding a legend for SNP distances if theres links.
    if (nrow(edges_filtered) > 0) {
      map <- map %>%
        addLegend(
          "bottomleft", 
          pal = pal_snp, 
          values = c(0, 20),
          title = "SNP Distance (≤20)", 
          opacity = 0.7
        )
    }
    # legend for the AMR resistance gradient, same pal/values pattern as the SNP legend above - amr_resistance_colour() is a true
    # colorNumeric() palette over 0-3, not a fixed set of swatches.
    map <- map %>%
      addLegend(
        "bottomright",
        pal = amr_resistance_colour,
        values = c(0, 3),
        title = paste0("Frontline AMR Score\n(", risk_source, ")"),
        opacity = 0.8,
        na.label = "No AMR data"
      )
    # adding controls to toggle layers on and off.
    map <- map %>%
      addLayersControl(
        overlayGroups = c("SNP Links", "Isolates"),
        options = layersControlOptions(collapsed = FALSE)
      ) %>%
      hideGroup("SNP Links")  
    # preparing data for JavaScript. 
    edges_json <- jsonlite::toJSON(data.frame(
      id = paste0("snp_link_", 1:nrow(edges_filtered)),
      snp_distance = edges_filtered$SNP_Distance,
      isolate1 = edges_filtered$Isolate1,
      isolate2 = edges_filtered$Isolate2,
      base_width = link_base_width,
      hover_width = link_hover_width,
      stringsAsFactors = FALSE
    ))
    # adding JavaScript for slider AND the cross-highlighting.
    ### JAVASCRIPT CODE HERE - NOT R ###
    map <- htmlwidgets::onRender(map, paste0('
      function(el, x) {
        var map = this;
        
        // store info about all our SNP links with connection data
        var edgesData = ', edges_json, ';
        
        // track OG styles so we can restore them
        var originalStyles = {
          links: {},
          markers: {}
        };
        
        // adding some custom CSS to position our slider at the top center
        var style = document.createElement("style");
        style.innerHTML = `
          .leaflet-top.leaflet-center {
            top: 10px;
            left: 50%;
            transform: translateX(-50%);
            position: absolute;
            pointer-events: none;
          }
          .leaflet-control-slider {
            pointer-events: auto;
          }
        `;
        document.head.appendChild(style);
        
        // create a custom spot for center-positioned controls
        map._controlCorners["center"] = L.DomUtil.create("div", "leaflet-top leaflet-center", map._controlContainer);
        
        // build our slider control
        var SliderControl = L.Control.extend({
          onAdd: function(map) {
            var container = L.DomUtil.create("div", "leaflet-control-slider");
            container.style.backgroundColor = "white";
            container.style.padding = "10px";
            container.style.borderRadius = "5px";
            container.style.boxShadow = "0 2px 4px rgba(0,0,0,0.2)";
            container.style.width = "250px";
            
            container.innerHTML = `
              <h5 style="margin-top: 0; margin-bottom: 10px; font-weight: bold;">SNP Distance Filter</h5>
              <div style="display: flex; align-items: center; gap: 10px;">
                <span style="font-size: 12px;">0</span>
                <input type="range" id="snp-distance-slider" min="0" max="20" value="20" step="1" style="flex: 1;">
                <span style="font-size: 12px;">20</span>
              </div>
              <div style="text-align: center; margin-top: 5px;">
                <span>Current threshold: <strong id="snp-distance-value">20</strong> SNPs</span>
              </div>
            `;
            
            // stop the slider from triggering map panning/zooming
            L.DomEvent.disableClickPropagation(container);
            L.DomEvent.disableScrollPropagation(container);
            
            return container;
          },
          
          onRemove: function(map) {
            // nothing to clean up
          }
        });
        
        // actually add the slider to the map
        var sliderControl = new SliderControl({ position: "center" });
        sliderControl.addTo(map);
        
        // helper function here to find a layer by its layerId
        function findLayerById(layerId) {
          var foundLayer = null;
          map.eachLayer(function(layer) {
            if (layer.options && layer.options.layerId === layerId) {
              foundLayer = layer;
            }
          });
          return foundLayer;
        }
        
        // helper function here to get original colour for a marker
        function getMarkerColor(layerId) {
          if (originalStyles.markers[layerId]) {
            return originalStyles.markers[layerId].color;
          }
          return "#036B99";  // Default fallback
        }
        
        // function to highlight an SNP link
        function highlightLink(linkLayer, isHover, edgeData) {
          if (isHover) {
            linkLayer.setStyle({
              color: "#FFFF00",  // bright yellow
              weight: edge.hover_width,  // use dynamic hover width
              opacity: 1.0
            });
          } else {
            // restore original style
            var linkId = linkLayer.options.layerId;
            if (originalStyles.links[linkId]) {
              linkLayer.setStyle(originalStyles.links[linkId]);
            }
          }
        }
        
        // function to highlight a marker
        function highlightMarker(markerLayer, highlightType) {
          if (highlightType === "primary") {
            // this is the hovered marker - making it as prominent as possible
            markerLayer.setStyle({
              radius: 10,
              fillColor: "#FFFFFF",
              color: "#FFFF00",
              weight: 3,
              fillOpacity: 1.0
            });
          } else if (highlightType === "connected") {
            // this is a connected marker - making it noticeable but less than primary
            markerLayer.setStyle({
              radius: 7,
              fillColor: markerLayer.options.color,
              color: "#FFFF00",
              weight: 2,
              fillOpacity: 1.0
            });
          } else {
            // restore OG style
            var markerId = markerLayer.options.layerId;
            if (originalStyles.markers[markerId]) {
              markerLayer.setStyle(originalStyles.markers[markerId]);
            }
          }
        }
        
        // function to show/hide links based on the slider value
        function updateSNPLinks(threshold) {
          edgesData.forEach(function(edge) {
            var layer = findLayerById(edge.id);
            
            if (layer) {
              if (edge.snp_distance <= threshold) {
                // show this link with OG style
                if (!originalStyles.links[edge.id]) {
                  originalStyles.links[edge.id] = {
                    color: layer.options.color,
                    weight: edge.base_width,  // use dynamic base width
                    opacity: 0.6
                  };
                }
                layer.setStyle(originalStyles.links[edge.id]);
              } else {
                // hide this link here
                layer.setStyle({ opacity: 0, weight: 0 });
              }
            }
          });
          
          document.getElementById("snp-distance-value").innerText = threshold;
        }
        
        // setting up hover events after map loads
        setTimeout(function() {
          // store OG marker styles
          map.eachLayer(function(layer) {
            if (layer instanceof L.CircleMarker && layer.options.layerId) {
              originalStyles.markers[layer.options.layerId] = {
                radius: layer.options.radius,
                fillColor: layer.options.color,
                color: layer.options.color,
                weight: 1,
                fillOpacity: layer.options.fillOpacity
              };
            }
          });
          
          // add hover events to SNP links
          edgesData.forEach(function(edge) {
            var linkLayer = findLayerById(edge.id);
            
            if (linkLayer) {
              // store OG link style w dynamic width
              if (!originalStyles.links[edge.id]) {
                originalStyles.links[edge.id] = {
                  color: linkLayer.options.color,
                  weight: edge.base_width,  // use dynamic base width
                  opacity: 0.6
                };
              }
              
              // hover over link
              linkLayer.on("mouseover", function(e) {
                // highlight the link itself
                highlightLink(linkLayer, true, edge);
                
                // highlight BOTH connected markers
                var marker1 = findLayerById(edge.isolate1);
                var marker2 = findLayerById(edge.isolate2);
                
                if (marker1) highlightMarker(marker1, "connected");
                if (marker2) highlightMarker(marker2, "connected");
              });
              
              // for when mouse leaves link
              linkLayer.on("mouseout", function(e) {
                // restore link
                highlightLink(linkLayer, false, edge);
                
                // restore markers
                var marker1 = findLayerById(edge.isolate1);
                var marker2 = findLayerById(edge.isolate2);
                
                if (marker1) highlightMarker(marker1, "restore");
                if (marker2) highlightMarker(marker2, "restore");
              });
            }
          });
          
          // adding hover events to isolate markers
          map.eachLayer(function(layer) {
            if (layer instanceof L.CircleMarker && layer.options.layerId) {
              var isolateId = layer.options.layerId;
              
              // hover over marker
              layer.on("mouseover", function(e) {
                // get current slider threshold
                var slider = document.getElementById("snp-distance-slider");
                var currentThreshold = slider ? parseInt(slider.value) : 20;
                
                // highlight this marker as primary
                highlightMarker(layer, "primary");
                
                // find all the connected links and markers
                edgesData.forEach(function(edge) {
                  var isConnected = false;
                  var partnerId = null;
                  
                  if (edge.isolate1 === isolateId) {
                    isConnected = true;
                    partnerId = edge.isolate2;
                  } else if (edge.isolate2 === isolateId) {
                    isConnected = true;
                    partnerId = edge.isolate1;
                  }
                  
                  if (isConnected) {
                    // only highlight if this link MEETS the current threshold
                    if (edge.snp_distance <= currentThreshold) {
                      // Highlight the link
                      var linkLayer = findLayerById(edge.id);
                      if (linkLayer) {
                        linkLayer.setStyle({
                          color: "#FFFF00",  // bright yellow
                          weight: edge.hover_width,  // use dynamic hover width
                          opacity: 1.0
                        });
                      }
                      
                      // highlight the partner marker
                      var partnerMarker = findLayerById(partnerId);
                      if (partnerMarker) {
                        highlightMarker(partnerMarker, "connected");
                      }
                    }
                  }
                });
              });
              
              // again mouse leaves marker
              layer.on("mouseout", function(e) {
                // get current slider threshold
                var slider = document.getElementById("snp-distance-slider");
                var currentThreshold = slider ? parseInt(slider.value) : 20;
                
                // restore this marker
                highlightMarker(layer, "restore");
                
                // restore all connected links and markers based on current threshold
                edgesData.forEach(function(edge) {
                  var isConnected = false;
                  var partnerId = null;
                  
                  if (edge.isolate1 === isolateId) {
                    isConnected = true;
                    partnerId = edge.isolate2;
                  } else if (edge.isolate2 === isolateId) {
                    isConnected = true;
                    partnerId = edge.isolate1;
                  }
                  
                  if (isConnected) {
                    // restore the link - but respect the slider threshold
                    var linkLayer = findLayerById(edge.id);
                    if (linkLayer) {
                      if (edge.snp_distance <= currentThreshold) {
                        // link should be visible - restore to normal visible state
                        highlightLink(linkLayer, false, edge);
                      } else {
                        // link should be hidden - restore to hidden state
                        linkLayer.setStyle({ opacity: 0, weight: 0 });
                      }
                    }
                    
                    // restore the partner marker
                    var partnerMarker = findLayerById(partnerId);
                    if (partnerMarker) highlightMarker(partnerMarker, "restore");
                  }
                });
              });
            }
          });
          
          // now set up slider functionality
          var slider = document.getElementById("snp-distance-slider");
          if (slider) {
            slider.addEventListener("input", function() {
              var threshold = parseInt(this.value);
              updateSNPLinks(threshold);
            });
            
            // start with all links visible
            updateSNPLinks(20);
          }
        }, 100);
        
        // ALSO update when the user toggles the SNP Links layer
        map.on("overlayadd", function(e) {
          if (e.name === "SNP Links") {
            var slider = document.getElementById("snp-distance-slider");
            if (slider) {
              updateSNPLinks(parseInt(slider.value));
            }
          }
        });
      }
    '))
    map
  }, error = function(e) {
    # if something goes wrong, still try to show basic map - resolve AMR resistance even in error mode.
    df_metadata <- resolve_amr_resistance(df_metadata)
    # adding jittering in error handler also.
    df_metadata_jittered <- df_metadata %>%
      group_by(latitude, longitude) %>%
      mutate(
        count_at_location = n(),
        position_in_group = row_number() - 1
      ) %>%
      ungroup() %>%
      mutate(
        latitude_adj = ifelse(count_at_location > 1,
                             latitude + runif(n(), -0.003, 0.003),
                             latitude),
        longitude_adj = ifelse(count_at_location > 1,
                              longitude + runif(n(), -0.003, 0.003),
                              longitude)
      )
    risk_source <- case_when(
      all(df_metadata_jittered$AMR_RESISTANCE_SOURCE == "OBSERVED", na.rm = TRUE) ~ "based on observed (phenotype) data",
      all(df_metadata_jittered$AMR_RESISTANCE_SOURCE == "PREDICTED", na.rm = TRUE) ~ "based on genotypic predictions",
      TRUE ~ "based on observed and/or predicted data"
    )
    # popup text for the Frontline AMR Score - see the main map block above for why the
    # "Frontline AMR Score: " lead-in is stripped here.
    amr_popup_text <- ifelse(
      is.na(df_metadata_jittered$AMR_RESISTANCE_SCORE),
      "Not available (no AMR genotype data)",
      sub("^Frontline AMR Score: ", "", df_metadata_jittered$AMR_RESISTANCE_LABEL)
    )
    # PopPUNK lineage + Geno7PET sublineage, as on the main map above. lineage_calls_for_isolates() returns "Not available" rather than
    # failing if the isolate names or the typing file aren't usable here.
    fallback_names <- if ("name" %in% names(df_metadata_jittered)) {
      df_metadata_jittered$name
    } else {
      rep(NA_character_, nrow(df_metadata_jittered))
    }
    fallback_lineage_calls <- lineage_calls_for_isolates(fallback_names,
                                                         params$sample_data$value$typing)
    df_metadata_jittered$poppunk_lineage_display     <- fallback_lineage_calls$poppunk_lineage
    df_metadata_jittered$geno7pet_sublineage_display <- fallback_lineage_calls$geno7pet_sublineage
    # show a simple map WITHOUT the SNP links.
    leaflet(df_metadata_jittered) %>%
      addProviderTiles(providers$OpenStreetMap.HOT) %>%
      addCircleMarkers(
        lng = ~longitude_adj,
        lat = ~latitude_adj,
        popup = ~paste0(
          "<strong>Isolate:</strong> ", df_metadata_jittered$name, "<br>",
          if ("date" %in% names(df_metadata_jittered)) paste0("<strong>Date:</strong> ", df_metadata_jittered$date, "<br>") else "",
          "<strong>PopPUNK lineage:</strong> ", df_metadata_jittered$poppunk_lineage_display, "<br>",
          "<strong>Geno7PET sublineage:</strong> ", df_metadata_jittered$geno7pet_sublineage_display, "<br>",
          "<strong>Frontline AMR Score:</strong> ", amr_popup_text
        ),
        color = ~amr_resistance_colour(AMR_RESISTANCE_SCORE),
        radius = 5,
        fillOpacity = 0.8
      ) %>%
      addLegend(
        "bottomright",
        pal = amr_resistance_colour,
        values = c(0, 3),
        title = paste0("Frontline AMR Score\n(", risk_source, ")"),
        opacity = 0.8,
        na.label = "No AMR data"
      )
  })
} else {
  cat("Required data for map is not available (SNP matrix or geographic coordinates).")
}
```


```{r snp-matrix, results='asis', echo=FALSE, message=FALSE, warning=FALSE}
# creating table for SNP matrix:
if (!is.null(params$sample_data$value$snp_matrix)) {
  snp_matrix <- params$sample_data$value$snp_matrix
  snp_matrix_dt <- DT::datatable(
    snp_matrix,
    options = list(pageLength = 10, lengthMenu = list(c(10, 25, 50, 100, -1), c('10', '25', '50', '100', 'All')), scrollX = TRUE),
    caption = 'Full SNP Matrix Table (7PET & non-7PET isolates)'
  )
  # display table.
  snp_matrix_dt
} else {
  cat("No SNP Matrix data available to display in table format.")
}
```

------------------------------------------------------------------------

# Isolate Collection Timeline by Frontline AMR Score (Genotypic)

> This interactive timeline displays the temporal distribution of genomic isolates stratified by the **Frontline AMR Score**, where each bar represents the number of isolates collected on a specific date and is colour-coded on a continuous gradient by that score: purple denotes no frontline resistance detected, progressively shifting through blue and green as predicted resistance increases, up to yellow for the maximum score of 3/3, and grey indicates no AMR data available. The Frontline AMR Score is an objective 0-3 value calculated solely from genomic predictions by Pathogenwatch and solely from predicted resistance to the 3 GTFCC-recommended frontline antibiotics for cholera (doxycycline, azithromycin, and ciprofloxacin [2]); no other antibiotic contributes to it. Each of those 3 antibiotics adds 1 point to the score if the isolate is predicted fully resistant to it, or 0.5 points if predicted partially (intermediate) resistant to it, so the score sums to a maximum of 3/3. A more detailed explanation of the score's calculation and colour criteria can be found further below in this section, alongside the geographic map, which uses the same colour scale. Here, users can hover over any bar or segment for a full breakdown of every predicted resistance level present on that date, not just the segment under the cursor, and should particularly monitor for temporal clustering of isolates with resistance to more frontline antibiotics (yellow/green segments), emergence patterns of resistance over time, and potential correlations with plasmid presence/absence in isolates.

```{r interactive-timeline-with-amr-test, echo=FALSE, message=FALSE, warning=FALSE, fig.width=12, fig.height=8}
# load in data & create table.
if (!is.null(params$sample_data$value$snp_matrix) && 
    !is.null(df_metadata) && 
    all(c("longitude", "latitude") %in% names(df_metadata))) {
  tryCatch({
    snp_matrix <- params$sample_data$value$snp_matrix
    # check if we received a dataframe or a matrix & convert appropriately.
    if (is.data.frame(snp_matrix) && ncol(snp_matrix) > 1) {
      # get the name of the 1st column.
      first_col_name <- names(snp_matrix)[1]
      row_ids <- snp_matrix[[first_col_name]]
      # convert to matrix
      snp_matrix <- as.matrix(snp_matrix[, -1])
      rownames(snp_matrix) <- row_ids
      colnames(snp_matrix) <- row_ids
    }
    df_metadata <- resolve_amr_resistance(df_metadata)
    message("Distinct AMR_RESISTANCE_SCORE values: ", paste(unique(df_metadata$AMR_RESISTANCE_SCORE), collapse=", "))
  }, error = function(e) {
    message("Error resolving AMR resistance: ", e$message, " - falling back to NOT_AVAILABLE")
    df_metadata$AMR_RESISTANCE_SCORE <<- NA_real_
    df_metadata$AMR_RESISTANCE_LABEL <<- "No Frontline AMR Score available (no AMR genotype data)"
    df_metadata$AMR_RESISTANCE_SOURCE <<- "NOT_AVAILABLE"
  })
} else {
  cat("Required data for map is not available (SNP matrix or geographic coordinates).")
}


# creating a sample timeline w/ AMR score colouring.
if (exists("df_metadata") && !is.null(df_metadata) && "parsed_date" %in% names(df_metadata)) {
  dataset_precision <- get_dataset_date_precision(df_metadata)
  message("Detected date precision for timeline: ", dataset_precision)
  # create the appropriate grouping BASED ON precision level.
  df_for_timeline <- df_metadata %>%
    filter(!is.na(parsed_date)) %>%
    mutate(
      timeline_group = case_when(
        dataset_precision == "year" ~ as.Date(paste0(format(parsed_date, "%Y"), "-01-01")),
        dataset_precision == "month" ~ as.Date(paste0(format(parsed_date, "%Y-%m"), "-01")),
        TRUE ~ parsed_date
      ),
      date_label = case_when(
        dataset_precision == "year" ~ format(parsed_date, "%Y"),
        dataset_precision == "month" ~ format(parsed_date, "%b %Y"),
        TRUE ~ format(parsed_date, "%d %b %Y")
      )
    )
  # build the basic timeline aggregated appropriately.
  basic_timeline <- df_for_timeline %>%
    count(timeline_group, date_label) %>%
    rename(parsed_date = timeline_group)
  amr_available <- FALSE
  if ("AMR_RESISTANCE_SCORE" %in% colnames(df_metadata)) {
    amr_test <- df_metadata$AMR_RESISTANCE_SCORE
    if (!is.null(amr_test) && length(amr_test) > 0) {
      non_na_count <- sum(!is.na(amr_test))
      if (non_na_count > 0) {
        amr_available <- TRUE
      }
    }
  }
  if (amr_available) {
    # AMR-coloured timeline, grouped by the exact resistance score rounded to the nearest 0.5 (0, 0.5, 1, 1.5, 2, 2.5, 3) + a separate
    # NOT_AVAILABLE group, rather than collapsing into the 4 coarse legend bands.
    timeline_with_amr <- df_for_timeline %>%
      mutate(
        AMR_SCORE_GROUP = ifelse(is.na(AMR_RESISTANCE_SCORE), "NOT_AVAILABLE", as.character(round(AMR_RESISTANCE_SCORE * 2) / 2))
      ) %>%
      count(timeline_group, date_label, AMR_SCORE_GROUP) %>%
      rename(parsed_date = timeline_group) %>%
      mutate(
        group_numeric = ifelse(AMR_SCORE_GROUP == "NOT_AVAILABLE", -1, suppressWarnings(as.numeric(AMR_SCORE_GROUP))),
        group_label = ifelse(AMR_SCORE_GROUP == "NOT_AVAILABLE", "No AMR data", paste0("Frontline AMR score ", AMR_SCORE_GROUP))
      )
    # 1 combined hover breakdown per date, listing every score group present on that date. Every segment on a date reuses the same
    # string, so hovering anywhere on the stack shows the full picture rather than one segment.
    date_breakdown <- timeline_with_amr %>%
      arrange(parsed_date, desc(group_numeric)) %>%
      group_by(parsed_date) %>%
      summarise(
        total = sum(n),
        breakdown_text = paste0(group_label, ": ", n, collapse = "<br>"),
        .groups = 'drop'
      )
    timeline_with_amr <- timeline_with_amr %>%
      left_join(date_breakdown, by = "parsed_date") %>%
      mutate(hover_text = paste0("Date: ", date_label, "<br>Total: ", total, "<br>", breakdown_text))
    # need to work out a sensible x-axis range so bars dont completely fill the plot.
    # this is especially important when we only have 1 or 2 years of data......
    min_date <- min(timeline_with_amr$parsed_date, na.rm = TRUE)
    max_date <- max(timeline_with_amr$parsed_date, na.rm = TRUE)
    # add padding BASED ON how granular the data is.
    x_range_padding <- if (dataset_precision == "year") {
      365  # a full year either side for yearly data.
    } else if (dataset_precision == "month") {
      45   # around 1.5 months either side for monthly data.
    } else {
      7    # a week either side for daily data.
    }
    # build the range in milliseconds (plotly uses epoch milliseconds for dates!!).
    x_axis_range <- c(
      as.numeric(min_date - x_range_padding) * 86400000,
      as.numeric(max_date + x_range_padding) * 86400000
    )
    # figure out how many unique time periods we have.
    n_dates <- length(unique(timeline_with_amr$parsed_date))
    # need to set bar width based on precision - prevents bars from overlapping.
    # the values are in milliseconds for plotly
    bar_width_ms <- if (dataset_precision == "year") {
      180 * 24 * 60 * 60 * 1000   # ~6 months width for yearly data.
    } else if (dataset_precision == "month") {
      20 * 24 * 60 * 60 * 1000    # ~20 days width for monthly data.
    } else if (n_dates <= 10) {
      NULL                         # uses lollipop style for sparse daily data (no width needed).
    } else {
      0.8 * 24 * 60 * 60 * 1000   # ~0.8 days for denser daily data.
    }
    # deciding whether to use lollipop (sparse) or bar (dense) visualisation...
    use_lollipop <- (n_dates <= 10) && (dataset_precision == "day")
    # if its lollipop...
    if (use_lollipop) {
      # use vertical lines (lollipop style).
      timeline_stacked <- timeline_with_amr %>%
        arrange(parsed_date, group_numeric) %>%
        group_by(parsed_date) %>%
        mutate(y_start = cumsum(n) - n, y_end = cumsum(n)) %>%
        ungroup()
      p <- plot_ly()
      # vertical lines for each score group present, highest resistance first, so the legend reads top-to-bottom in a sensible order.
      score_groups_present <- timeline_stacked %>%
        distinct(AMR_SCORE_GROUP, group_numeric) %>%
        arrange(desc(group_numeric)) %>%
        pull(AMR_SCORE_GROUP)
      for (grp in score_groups_present) {
        band_data <- filter(timeline_stacked, AMR_SCORE_GROUP == grp)
        if (nrow(band_data) > 0) {
          grp_colour <- if (grp == "NOT_AVAILABLE") "#9E9E9E" else amr_resistance_colour(as.numeric(grp))
          for (i in 1:nrow(band_data)) {
            p <- p %>% add_trace(
              x = rep(band_data$parsed_date[i], 2),
              y = c(band_data$y_start[i], band_data$y_end[i]),
              type = "scatter", mode = "lines",
              line = list(color = grp_colour, width = 15),
              showlegend = if(i == 1) TRUE else FALSE,
              name = band_data$group_label[i],
              hoverinfo = "text",
              hovertext = band_data$hover_text[i]
            )
          }
        }
      }
      p <- p %>% layout(
        title = "Isolate Collection Timeline by Predicted AMR Resistance (Genotypic)",
        xaxis = list(title = "Collection Date", type = "date", range = x_axis_range),
        yaxis = list(title = "Number of Isolates", rangemode = "tozero", dtick = 1),
        showlegend = TRUE
      )
    } else {
      # if its dense data or non-daily precision:
      # use bar chart.
      p <- plot_ly()
      # setting x-axis format based on precision.
      x_tick_format <- case_when(
        dataset_precision == "year" ~ "%Y",
        dataset_precision == "month" ~ "%b %Y",
        TRUE ~ "%d %b %Y"
      )
      # setting x-axis tick spacing.
      x_dtick <- if (dataset_precision == "year") {
        "M12"
      } else if (dataset_precision == "month") {
        "M1"
      } else {
        NULL
      }
      # adding bars for each score group actually present, highest resistance first.
      score_groups_present <- timeline_with_amr %>%
        distinct(AMR_SCORE_GROUP, group_numeric) %>%
        arrange(desc(group_numeric)) %>%
        pull(AMR_SCORE_GROUP)
      for (grp in score_groups_present) {
        band_data <- filter(timeline_with_amr, AMR_SCORE_GROUP == grp)
        if (nrow(band_data) > 0) {
          grp_colour <- if (grp == "NOT_AVAILABLE") "#9E9E9E" else amr_resistance_colour(as.numeric(grp))
          p <- p %>% add_trace(
            data = band_data,
            x = ~parsed_date, y = ~n, type = "bar", name = band_data$group_label[1],
            marker = list(color = grp_colour),
            width = bar_width_ms,
            hovertext = ~hover_text,
            hoverinfo = "text"
          )
        }
      }
      # building x-axis config WITH padding so the bars dont swamp the whole plot...
      x_axis_config <- list(
        title = "Collection Date",
        type = "date",
        tickformat = x_tick_format,
        range = x_axis_range
      )
      if (!is.null(x_dtick)) {
        x_axis_config$dtick <- x_dtick
      }
      p <- p %>% layout(
        title = "Isolate Collection Timeline by Predicted AMR Resistance (Genotypic)",
        xaxis = x_axis_config,
        yaxis = list(title = "Number of Isolates", dtick = 1),
        barmode = "stack"
      )
    }
  } else {
    # build simple timeline without AMR colouring here.
    n_dates <- nrow(basic_timeline)
    use_lollipop <- (n_dates <= 10) && (dataset_precision == "day")
    # working out a sensible x-axis range so bars dont completely fill the plot.
    min_date <- min(basic_timeline$parsed_date, na.rm = TRUE)
    max_date <- max(basic_timeline$parsed_date, na.rm = TRUE)
    x_range_padding <- if (dataset_precision == "year") {
      365
    } else if (dataset_precision == "month") {
      45
    } else {
      7
    }
    x_axis_range <- c(
      as.numeric(min_date - x_range_padding) * 86400000,
      as.numeric(max_date + x_range_padding) * 86400000
    )
    # setting bar width based on precision: 
    bar_width_ms <- if (dataset_precision == "year") {
      180 * 24 * 60 * 60 * 1000   # ~6 months width for yearly data.
    } else if (dataset_precision == "month") {
      20 * 24 * 60 * 60 * 1000    # ~20 days width for monthly data.
    } else if (n_dates <= 10) {
      NULL                         # use lollipop style for sparse daily data (no width needed).
    } else {
      0.8 * 24 * 60 * 60 * 1000   # ~0.8 days for dense daily data.
    }
    if (use_lollipop) {
      p <- plot_ly()
      for (i in 1:nrow(basic_timeline)) {
        p <- p %>% add_trace(
          x = rep(basic_timeline$parsed_date[i], 2),
          y = c(0, basic_timeline$n[i]),
          type = "scatter", mode = "lines",
          line = list(color = "#036A99", width = 15),
          showlegend = FALSE,
          hoverinfo = "text",
          hovertext = paste("Date:", basic_timeline$date_label[i], "<br>Isolates:", basic_timeline$n[i])
        )
      }
      p <- p %>% layout(
        title = "Isolate Collection Timeline",
        xaxis = list(title = "Collection Date", type = "date", range = x_axis_range),
        yaxis = list(title = "Number of Isolates", rangemode = "tozero", dtick = 1)
      )
    } else {
      x_tick_format <- case_when(
        dataset_precision == "year" ~ "%Y",
        dataset_precision == "month" ~ "%b %Y",
        TRUE ~ "%d %b %Y"
      )
      # set x-axis tick spacing.
      x_dtick <- if (dataset_precision == "year") {
        "M12"
      } else if (dataset_precision == "month") {
        "M1"
      } else {
        NULL
      }
      x_axis_config <- list(
        title = "Collection Date",
        type = "date",
        tickformat = x_tick_format,
        range = x_axis_range
      )
      if (!is.null(x_dtick)) {
        x_axis_config$dtick <- x_dtick
      }
      p <- plot_ly(
        basic_timeline,
        x = ~parsed_date,
        y = ~n,
        type = "bar",
        marker = list(color = "#036A99"),
        width = bar_width_ms,
        hovertext = ~paste("Date:", date_label, "<br>Isolate:", n),
        hoverinfo = "text"
      ) %>%
      layout(
        title = "Isolate Collection Timeline",
        xaxis = x_axis_config,
        yaxis = list(title = "Number of Isolates", dtick = 1)
      )
    }
  }
  p
} else {
  cat("No timeline data available")
}
```

```{r timeline-undated-note, results='asis', echo=FALSE, message=FALSE, warning=FALSE}
# isolates with no collection date cannot be placed on the timeline above, so say how many were left off rather than let the bar totals silently disagree with the isolate count.
if (!is.null(df_metadata) && "parsed_date" %in% names(df_metadata)) {
  n_undated <- sum(is.na(df_metadata$parsed_date))
  if (n_undated > 0 && n_undated < nrow(df_metadata)) {
    cat(sprintf("\n\n> **Note:** %d of the %d isolates in this report have no collection date in the metadata file and are not shown on this timeline.\n\n",
                n_undated, nrow(df_metadata)))
  }
}
```

------------------------------------------------------------------------

```{r amr-resistance-gradient-criteria, results='asis', echo=FALSE, warning=FALSE, message=FALSE}
# AMR resistance description:
cat('> **What is the Frontline AMR Score?** It is an objective, 0-3 score calculated solely from Pathogenwatch\'s genomic predictions and solely from predicted resistance to these 3 GTFCC-recommended frontline antibiotics for cholera treatment. No other antibiotic tested in the uploaded Antibiotics.csv contributes to this score:\n')
cat('> \n')
cat('> • **Doxycycline (DOX)** - frontline antibiotic treatment for adults\n')
cat('> \n')
cat('> • **Azithromycin (AZM)** - preferred for children and pregnant women\n')
cat('> \n')
cat('> • **Ciprofloxacin (CIP)** - previously widely used; now monitored for rising resistance\n')
cat('> \n')
cat('> **How the score is calculated:** for each of the 3 frontline antibiotics above, an isolate scores **1 point** if predicted fully **resistant**, **0.5 points** if predicted to have **partial (intermediate)** resistance, and **0 points** if no resistance is predicted. These 3 per-antibiotic values are summed to give the final score out of 3 (e.g. resistant to 2 antibiotics plus partial resistance to the third = 1 + 1 + 0.5 = 2.5/3). Each isolate\'s score is shown on a continuous colour gradient - dark purple means a score near 0 (little to no predicted frontline resistance), yellow means a score of 3/3:\n')
cat('> \n')
cat('> **Score of 3/3** (<span style="color:#FDE725">yellow</span>): full predicted resistance to all three - DOX + AZM + CIP. Indicates the potential for complete loss of recommended antibiotic treatments.\n')
cat('> \n')
cat('> *(A score of 2.5/3 - full predicted resistance to 2 antibiotics plus predicted partial resistance to the 3rd - falls between this band and the next.)*\n')
cat('> \n')
cat('> **Score of 2/3** (<span style="color:#35B779">green</span>): equivalent to full predicted resistance to two of the three key antibiotics (or partial resistance to two (0.5 + 0.5) along with full predicted resistance to one).\n')
cat('> \n')
cat('> *(A score of 1.5/3 - full predicted resistance to 1 antibiotic plus predicted partial resistance to a 2nd, or predicted partial resistance to all 3 - falls between this band and the next.)*\n')
cat('> \n')
cat('> **Score of 1/3** (<span style="color:#31688E">blue</span>): equivalent to full predicted resistance to one of the three (or predicted partial resistance to two). At least one effective frontline antibiotic likely remains available.\n')
cat('> \n')
cat('> *(A score of 0.5/3 - predicted partial resistance to exactly 1 antibiotic - falls between this band and the next.)*\n')
cat('> \n')
cat('> **Score of 0/3, no frontline resistance detected** (<span style="color:#440154">dark purple</span>): no predicted resistance, full or partial, to DOX, AZM, or CIP.\n')
cat('> \n')
cat('> **No AMR data available** (grey): shown when no genotype (Antibiotics.csv) data was available to calculate a score for an isolate.\n')
cat('> \n')
cat('> As a genomic report card, this score always reflects Pathogenwatch\'s predicted resistance calls only - it does not incorporate laboratory-observed (AST or MIC testing) results, even where these have been supplied in the private metadata. Any laboratory-observed phenotypic data supplied is instead compared against Pathogenwatch\'s predictions in the separate phenotype-genotype concordance section, so you can check whether your laboratory results agree with Pathogenwatch\'s genomic predictions.\n')
cat('> \n')
cat('> This AMR resistance framework aligns with recommendations from the World Health Organization (WHO) and Global Task Force on Cholera Control (GTFCC) for cholera case management and antimicrobial surveillance [2][9]. In their 2022 Interim Technical Note titled "Use of antibiotics for the treatment and control of cholera", The GTFCC states that \'given that all antibiotics used against cholera have had documented resistance, the choice of empiric antibiotic should be guided by sensitivity to the local *V. cholerae* strain. When documented to be susceptible, doxycycline is the first choice of treatment for all patients: adults, including pregnant women, and children. Ciprofloxacin or azithromycin can be used as alternatives in situations where there is doxycycline resistance. Erythromycin and tetracycline are less preferred options [2].\'\n')
cat('> \n')
cat('**Partial Resistance (intermediate genotype):** Partial resistance indicates that incomplete genetic components of an antimicrobial resistance mechanism are detected in an isolate - this can be predicted from genotype data, and counts as half of a full resistance call in the gradient above. These isolates are predicted to exhibit reduced antibiotic susceptibility but may not confer complete resistance. The phenotypic expression of partial resistance can be variable. For detailed information on detected resistance mechanisms, refer to the AMR genotype heatmap.\n')
```

**Per-isolate Frontline AMR Score breakdown**

> The table below shows, for every isolate, its predicted resistance to each of the 3 GTFCC frontline antibiotics individually, alongside the resulting combined Frontline AMR Score - so you can see exactly which antibiotic(s) are driving each isolate's score, not just the final number. Cells are coloured on the same viridis gradient used for the score throughout this report: dark purple/blue = little to no predicted frontline resistance, green = predicted partial (intermediate) resistance, yellow = full predicted resistance. Click a column header to sort.

```{r frontline-amr-breakdown-table, echo=FALSE, message=FALSE, warning=FALSE}
if (!is.null(params$sample_data$value$amr) && !is.null(df_metadata)) {
  tryCatch({
    amr_bd <- params$sample_data$value$amr
    amr_bd_name_col <- find_name_column(amr_bd)
    if (is.null(amr_bd_name_col)) {
      amr_bd_name_col <- names(amr_bd)[1]
    }
    # identify the 3 frontline antibiotic columns by flexy name matching, since Pathogenwatchs export column names & order have changed before.
    amr_bd_cols_lower <- tolower(names(amr_bd))
    find_col <- function(patterns) {
      idx <- which(amr_bd_cols_lower %in% patterns)
      if (length(idx) == 0) NULL else names(amr_bd)[idx[1]]
    }
    doxy_col <- find_col(c("doxycycline", "doxy", "dox"))
    azi_col  <- find_col(c("azithromycin", "azithro", "azm", "azi"))
    cipro_col <- find_col(c("ciprofloxacin", "cipro", "cip"))
    if (is.null(doxy_col) || is.null(azi_col) || is.null(cipro_col)) {
      stop("Could not identify all 3 frontline antibiotic columns in Antibiotics.csv")
    }
    # map each antibiotic call to its 0/0.5/1 score contribution (see amr_resistance_score func. in utils.R) and a reader-facing label.
    call_to_value <- function(x) {
      case_when(
        toupper(as.character(x)) == "RESISTANT" ~ 1,
        toupper(as.character(x)) == "INTERMEDIATE" ~ 0.5,
        toupper(as.character(x)) == "NOT_FOUND" ~ 0,
        TRUE ~ NA_real_
      )
    }
    call_to_label <- function(x) {
      case_when(
        toupper(as.character(x)) == "RESISTANT" ~ "Resistant",
        toupper(as.character(x)) == "INTERMEDIATE" ~ "Partial",
        toupper(as.character(x)) == "NOT_FOUND" ~ "Not found",
        TRUE ~ "No data"
      )
    }
    breakdown_df <- data.frame(
      Isolate = amr_bd[[amr_bd_name_col]],
      Doxycycline = call_to_label(amr_bd[[doxy_col]]),
      Azithromycin = call_to_label(amr_bd[[azi_col]]),
      Ciprofloxacin = call_to_label(amr_bd[[cipro_col]]),
      stringsAsFactors = FALSE
    )
    # bring in each isolate's combined Frontline AMR Score via the shared resolver, so this table cannot drift from the map or timeline.
    df_metadata_scored <- resolve_amr_resistance(df_metadata)
    meta_name_col <- find_name_column(df_metadata_scored)
    score_lookup <- df_metadata_scored %>%
      select(all_of(meta_name_col), AMR_RESISTANCE_SCORE) %>%
      rename(Isolate = !!sym(meta_name_col))
    breakdown_df <- breakdown_df %>%
      left_join(score_lookup, by = "Isolate") %>%
      rename(`Frontline AMR Score` = AMR_RESISTANCE_SCORE)
    cell_colour <- leaflet::colorNumeric("viridis", domain = c(0, 1), na.color = "#9E9E9E")
    antibiotic_bg <- DT::styleEqual(
      c("Resistant", "Partial", "Not found", "No data"),
      c(cell_colour(1), cell_colour(0.5), cell_colour(0), "#9E9E9E")
    )
    antibiotic_fg <- DT::styleEqual(
      c("Resistant", "Partial", "Not found", "No data"),
      c("black", "white", "white", "black")
    )
    score_levels <- c(0, 0.5, 1, 1.5, 2, 2.5, 3)
    score_bg <- DT::styleEqual(score_levels, amr_resistance_colour(score_levels))
    score_fg <- DT::styleEqual(score_levels, c("white", "white", "white", "white", "black", "black", "black"))
    dt <- DT::datatable(
      breakdown_df,
      options = list(pageLength = 15, scrollX = TRUE, order = list(list(4, 'desc'))),
      rownames = FALSE,
      caption = "Per-isolate predicted resistance to each of the 3 GTFCC frontline antibiotics, and the resulting Frontline AMR Score."
    ) %>%
      DT::formatStyle("Doxycycline", backgroundColor = antibiotic_bg, color = antibiotic_fg) %>%
      DT::formatStyle("Azithromycin", backgroundColor = antibiotic_bg, color = antibiotic_fg) %>%
      DT::formatStyle("Ciprofloxacin", backgroundColor = antibiotic_bg, color = antibiotic_fg) %>%
      DT::formatStyle("Frontline AMR Score", backgroundColor = score_bg, color = score_fg)
    dt
  }, error = function(e) {
    message("Error building Frontline AMR Score breakdown table: ", e$message)
    cat("Per-isolate breakdown table unavailable - could not identify all 3 frontline antibiotic columns in the uploaded Antibiotics.csv.")
  })
} else {
  cat("No AMR genotype data available to build the per-isolate breakdown table.")
}
```

------------------------------------------------------------------------

# Appendix

```{r references, results='asis', echo=FALSE, warning=FALSE, message=FALSE}
# reference list:
cat('<div class="references-section">')
cat('<h3>References</h3>')


references <- list(
  list(
    authors = "Global Task Force on Cholera Control (GTFCC)",
    year = "2022",
    title = "Cholera-Free Status Documentation, Recognition, Maintenance By The GTFCC",
    journal = "GTFCC Technical Guidelines",
    details = "https://www.gtfcc.org/wp-content/uploads/2022/02/7th-meeting-of-the-gtfcc-working-group-on-surveillance-2022-raoul-kamadjieu.pdf"
  ),
  list(
    authors = "Global Task Force on Cholera Control (GTFCC)",
    year = "2022",
    title = "Interim Technical Note - Use of antibiotics for the treatment and control of cholera",
    journal = "GTFCC Technical Guidelines",
    details = "https://www.gtfcc.org/wp-content/uploads/2025/02/gtfcc-technical-note-on-use-of-antibiotics-for-the-treatment-of-cholera.pdf"
  ),
  list(
    authors = "Sjölund-Karlsson, M., et al.",
    year = "2011",
    title = "Drug-Resistance Mechanisms in *Vibrio cholerae* O1 Outbreak Strain, Haiti",
    journal = "Emerging Infectious Diseases",
    details = "17(11): 2151–2154"
  ),
    list(
    authors = "Kaas, R.S., et al.",
    year = "2016",
    title = "The Lake Chad Basin, an Isolated and Persistent Reservoir of *Vibrio cholerae* O1: A Genomic Insight into the Outbreak in Cameroon, 2010",
    journal = "PLOS ONE",
    details = "11(5): e0155691"
  ),
  list(
    authors = "Siriphap, A., et al.",
    year = "2017",
    title = "Characterization and Genetic Variation of *Vibrio cholerae* Isolated from Clinical and Environmental Sources in Thailand",
    journal = "PLOS ONE",
    details = "12(1): e0169324"
  ),
  list(
    authors = "Weill, F.-X., et al.",
    year = "2017",
    title = "Genomic history of the seventh pandemic of cholera in Africa",
    journal = "Science",
    details = "358: 785–789"
  ),
  list(
    authors = "Mutreja, A., et al.",
    year = "2011",
    title = "Evidence for several waves of global transmission in the seventh cholera pandemic",
    journal = "Nature", 
    details = "477(7365): 462–465"
  ),
  list(
    authors = "Mutreja, A. and Dougan, G.",
    year = "2020",
    title = "Molecular epidemiology and intercontinental spread of cholera",
    journal = "Vaccine",
    details = "38: A46–A51"
  ),
  list(
    authors = "World Health Organization (WHO)",
    year = "2017",
    title = "Guidelines on cholera control",
    journal = "WHO Guidelines",
    details = "Geneva: World Health Organization"
  )
)


for (i in 1:length(references)) {
  ref <- references[[i]]
  # Format: [1] Authors (Year). Title. *Journal*, Details.
  cat(paste0('[', i, '] ', ref$authors, ' (', ref$year, '). ', 
             ref$title, '. *', ref$journal, '*, ', ref$details, '.\n\n'))
}


cat('</div>')
cat('<div class="references-section">')
cat('<h3>Analysis Platform</h3>')
cat('> **Pathogenwatch Platform:** All genomic analyses were performed using the Pathogenwatch platform (https://pathogen.watch) (last tested on v96), a web-based tool for microbial genomic epidemiology developed by the Centre for Genomic Pathogen Surveillance.\n')
cat('> \n')
cat('> **Vibriowatch Dataset:** *Vibrio cholerae* genomic characterisation, including MLST typing, antimicrobial resistance prediction, virulence factor detection, and phylogenetic analysis, was carried out using Pathogenwatch\'s species-specific analysis tools. Isolates were placed in their genomic context using the curated Vibriowatch dataset of 6,014 *V. cholerae* genomes and their associated metadata.\n')
cat('</div>')
cat('<div class="references-section">')
cat('<h3>Report Information</h3>')
cat('> **Report Generator:** This report was generated using **VibReport**, a custom R Shiny application specifically developed for automated cholera genomic surveillance reporting.\n')
cat('> \n')
cat('> **Application Features:** VibReport integrates multiple genomic analysis output report types to provide standardised, presentation-ready reports for public health decision-making at multiple technical levels.\n')
cat('</div>')
cat('<div style="background-color: #fff3cd; border: 2px solid #ffc107; border-radius: 5px; padding: 15px; margin: 20px 0;">')
cat('<h4 style="color: #856404; margin-top: 0;">⚠️ Note</h4>')
cat('<p style="margin-bottom: 0;">VibReport is a research tool only - it is not a diagnostic tool.</p>')
cat('</div>')
```

------------------------------------------------------------------------
````
