## Supplementary material for "Automated genomic surveillance report cards to enable pathogen control and elimination exemplified by cholera": File S1: level_2_report.Rmd

````
---
title: "`r params$report_title`"
date: "`r params$report_date`"
output: 
  html_document:
    toc: true
    toc_float: TRUE
    number_sections: true
    code_folding: hide
    df_print: paged
    theme: flatly
    highlight: tango
    css: "style.css"
    self_contained: true
params:
  report_title: "Level 2 Report - Cholera Genomic Analysis"
  report_date: !r Sys.Date()
  metadata: NULL
  tree_data: NULL
  tree_metadata: NULL
  sample_data:
    value:
      typing: NULL
      amr: NULL
      vir: NULL
      snp_matrix: NULL
      df_stats: NULL
      df_mlst: NULL
      score_matrix: NULL
      amr_genes: NULL
      snp_data: NULL
      df_inctyper: NULL
---

```{=html}
<style>
h1 {
  color: #71319D;  
}
h2 {
  color: #036A99;  
}
h3 {
  color: #16a085; 
}
.toc-content {
  padding-top: 20px;
}
.main-container {
  max-width: 1200px;
  margin-left: auto;
  margin-right: auto;
}
.panel-heading {
  cursor: pointer;
}
.summary-box {
  border-left: 4px solid #18BC9C;
  padding: 10px 20px;
  background-color: #f8f9fa;
  margin-bottom: 20px;
  border-radius: 0 5px 5px 0;
}
.alert-heading {
  color: #18BC9C;
  font-weight: bold;
}
.implications-box {
  border-left: 4px solid #18BC9C;
  padding: 10px 20px;
  background-color: #f8f9fa;
  margin-bottom: 20px;
  border-radius: 0 5px 5px 0;
}
.references-section {
  border-left: 4px solid #2C3E50;
  padding: 15px 20px;
  background-color: #f8f9fa;
  margin: 20px 0;
  border-radius: 0 5px 5px 0;
}

.references-section h3 {
  color: #2C3E50;
  margin-top: 0;
  font-weight: bold;
}

.methodology-note {
  border-left: 4px solid #8E44AD;
  padding: 15px 20px;
  background-color: #f4f3f8;
  margin: 20px 0;
  border-radius: 0 5px 5px 0;
}

.methodology-note h4 {
  color: #8E44AD;
  margin-top: 0;
  font-weight: bold;
}

.report-credits {
  border-left: 4px solid #16A085;
  padding: 15px 20px;
  background-color: #f0fffe;
  margin: 20px 0;
  border-radius: 0 5px 5px 0;
}

.report-credits h4 {
  color: #16A085;
  margin-top: 0;
  font-weight: bold;
}
</style>
```

```{r setup, include=FALSE}
#################################
### LEVEL 2 REPORT TEMPLATE ###
#################################
#
#
# knitr setup & load libraries.
knitr::opts_chunk$set(echo = FALSE, warning = FALSE, message = FALSE)
library(DT)
library(readr)  
library(heatmaply)
library(tidyverse)
library(pheatmap)
library(knitr)
library(plotly)
library(leaflet)
library(dplyr)
library(janitor)
library(ggtree)
library(treeio)
library(ggplot2)
library(ggiraph)
library(ggnewscale)
library(geosphere)
library(RColorBrewer)
library(glue)
library(purrr)
library(htmltools)
library(htmlwidgets)
library(RColorBrewer)
library(gridExtra)


# source utils.R: knitr sets the working directory to this templates own directory, but utils.R lives one level up at the app root,
# so resolve the path properly & warn loudly if it genuinely cant be found.
utils_path <- Find(file.exists, c("utils.R",
                                  file.path("..", "utils.R"),
                                  file.path(dirname(getwd()), "utils.R")))
if (!is.null(utils_path)) {
  source(utils_path)
} else {
  warning("utils.R could not be located from ", getwd(),
          " - falling back to whatever definitions are already loaded in this R session.")
}


# this report is self-contained, so every charts JS/CSS/fonts get base64'd into the single .html that the user downloads. Shrinking plotly.js from its full size bundle to the smaller cartesian one - these reports only draw scatter/bar/heatmap traces. Applies to every plotly chart below, including the ones heatmaply() produces. See utils.R...
if (exists("enable_compact_plotly_bundle")) enable_compact_plotly_bundle()


# fallback definitions in case utils.R didnt load properly.
if (!exists("get_dataset_date_precision")) {
  get_dataset_date_precision <- function(df) {
    if (!"date_precision" %in% names(df)) {
      return("day")
    }
    precisions <- df$date_precision[!is.na(df$date_precision)]
    if (length(precisions) == 0) return("day")
    if ("year" %in% precisions) return("year")
    if ("month" %in% precisions) return("month")
    return("day")
  }
}


if (!exists("detect_date_precision")) {
  detect_date_precision <- function(date_value) {
    value <- as.character(date_value)
    if (is.na(value) || trimws(value) == "") return(NA_character_)
    clean_value <- trimws(value)
    clean_value <- gsub("\\b(\\d{1,2})(st|nd|rd|th)\\b", "\\1", clean_value, ignore.case = TRUE)
    if (grepl("^\\d{4}$", clean_value)) return("year")
    month_year_patterns <- c("^[A-Za-z]+ \\d{4}$", "^\\d{1,2}/\\d{4}$", "^\\d{1,2}-\\d{4}$", "^\\d{4}-\\d{1,2}$", "^\\d{4}/\\d{1,2}$")
    for (pattern in month_year_patterns) {
      if (grepl(pattern, clean_value, ignore.case = TRUE)) return("month")
    }
    full_date_patterns <- c("\\d{1,2}[/-]\\d{1,2}[/-]\\d{2,4}", "\\d{1,2} [A-Za-z]+ \\d{4}", "[A-Za-z]+ \\d{1,2},? \\d{4}", "\\d{4}[/-]\\d{1,2}[/-]\\d{1,2}")
    for (pattern in full_date_patterns) {
      if (grepl(pattern, clean_value, ignore.case = TRUE)) return("day")
    }
    if (grepl("\\b(19|20)\\d{2}\\b", clean_value)) return("year")
    return(NA_character_)
  }
}

# fallback for add_parsed_dates.
if (!exists("add_parsed_dates") || !("date_precision" %in% names(formals(add_parsed_dates)))) {
  add_parsed_dates <- function(df, date_col_name = NULL) {
    # find date column.
    if (is.null(date_col_name)) {
      possible_names <- c("date", "DATE", "Date", "DATE.1", "date.1", 
                          "collection_date", "COLLECTION_DATE", "year", "YEAR")
      for (name in possible_names) {
        if (name %in% names(df)) {
          date_col_name <- name
          break
        }
      }
    }
    if (is.null(date_col_name) || !date_col_name %in% names(df)) {
      df$parsed_date <- as.Date(NA)
      df$date_precision <- NA_character_
      return(df)
    }
    # parse dates using existing function / inline.
    if (exists("parse_date_for_display")) {
      df$parsed_date <- parse_date_for_display(df[[date_col_name]])
    } else {
      # inline simple date parsing.
      df$parsed_date <- as.Date(rep(NA, nrow(df)))
      for (i in seq_len(nrow(df))) {
        val <- as.character(df[[date_col_name]][i])
        if (!is.na(val) && trimws(val) != "") {
          # try year ONLY.
          if (grepl("^\\d{4}$", trimws(val))) {
            df$parsed_date[i] <- as.Date(paste0(trimws(val), "-07-01"))
          } else {
            # try standard formats.
            for (fmt in c("%d %B %Y", "%d %b %Y", "%d/%m/%Y", "%Y-%m-%d")) {
              test <- tryCatch(as.Date(val, format = fmt), error = function(e) NA)
              if (!is.na(test)) { df$parsed_date[i] <- test; break }
            }
          }
        }
      }
    }
    # detect precision for each date.
    df$date_precision <- sapply(df[[date_col_name]], detect_date_precision)
    return(df)
  }
}
```

```{r girafe-font-aliases, results='asis'}
# zero-byte @font-face rules aliasing the Liberation font names used by the ggiraph figures onto fonts the reader already has.
# Paired with girafe_font_set() at the girafe() call. 
if (exists("girafe_font_face_css")) cat(girafe_font_face_css())
```

```{r quality-filtering-phase1, echo=FALSE, message=FALSE, warning=FALSE}
# PHASE 1 QUALITY FILTERING: this identifies isolates with >=3 suboptimal metrics and excludes them from GTFCC implications...
failing_samples <- character(0)
samples_passing_quality <- character(0)
n_failing_samples <- 0
assembly_quality_score <- 0
total_samples_assessed <- 0
detailed_metrics <- list()
outlier_samples <- character(0)
data_quality_acceptable <- FALSE
# store total samples submitted (before any exclusions).
total_samples_submitted <- nrow(params$metadata)  # start w/ metadata count.


# quality thresholds.
thresholds <- list(
  n50 = list(excellent = 250000, good = 150000),
  contigs = list(excellent = 700, good = 800),
  length = list(min_good = 3300000, max_good = 5300000, min_acceptable = 3100000, max_acceptable = 5500000),
  gc = list(min_good = 41.3, max_good = 48.6, min_acceptable = 40, max_acceptable = 50)
)


if (!is.null(params$sample_data$value$df_stats)) {
  df_stats <- params$sample_data$value$df_stats
  total_samples_submitted <- nrow(df_stats)
  sample_name_col <- NULL
  possible_name_cols <- c("NAME", "name", "Name", "Sample", "sample", "ID", "id", "Genome.Name", "genome_name")
  for (col in possible_name_cols) {
    if (col %in% names(df_stats)) {
      sample_name_col <- col
      break
    }
  }
  if (is.null(sample_name_col)) {
    df_stats$Sample_ID <- paste0("Sample_", 1:nrow(df_stats))
    sample_name_col <- "Sample_ID"
  }
  genome_length_col <- if("GENOME LENGTH" %in% names(df_stats)) {
    "GENOME LENGTH"
  } else if("genome_length" %in% names(df_stats)) {
    "genome_length"
  } else {
    NULL
  }
  # PHASE 1: IDENTIFY FAILING SAMPLES (>=3 suboptimal metrics):
  # these samples will be excluded from GTFCC assessment.
  for (i in 1:nrow(df_stats)) {
    suboptimal_count <- 0
    # check N50.
    if (!is.na(df_stats$N50[i]) && df_stats$N50[i] < thresholds$n50$good) {
      suboptimal_count <- suboptimal_count + 1
    }
    # check contigs.
    if ("NO. CONTIGS" %in% names(df_stats)) {
      if (!is.na(df_stats$`NO. CONTIGS`[i]) && df_stats$`NO. CONTIGS`[i] > thresholds$contigs$good) {
        suboptimal_count <- suboptimal_count + 1
      }
    }
    # check genome length.
    if (!is.null(genome_length_col) && !is.na(df_stats[[genome_length_col]][i])) {
      length_val <- df_stats[[genome_length_col]][i]
      if (length_val < thresholds$length$min_acceptable || length_val > thresholds$length$max_acceptable) {
        suboptimal_count <- suboptimal_count + 1
      }
    }
    # check GC content.
    if ("% GC CONTENT" %in% names(df_stats)) {
      if (!is.na(df_stats$`% GC CONTENT`[i])) {
        gc_val <- df_stats$`% GC CONTENT`[i]
        if (gc_val < thresholds$gc$min_acceptable || gc_val > thresholds$gc$max_acceptable) {
          suboptimal_count <- suboptimal_count + 1
        }
      }
    }
    # categorise sample based on suboptimal count.
    if (suboptimal_count >= 3) {
      failing_samples <- c(failing_samples, df_stats[[sample_name_col]][i])
    } else {
      samples_passing_quality <- c(samples_passing_quality, df_stats[[sample_name_col]][i])
    }
  }
  n_failing_samples <- length(failing_samples)
  n_passing_samples <- total_samples_submitted - n_failing_samples
  # update the isolate_count variable to reflect only samples meeting quality thresholds.
  isolate_count <- n_passing_samples
  # also store as outlier_samples for backwards compatibility.
  outlier_samples <- failing_samples
  # set total_samples_assessed variable for phase 2.
  total_samples_assessed <- isolate_count
}
```

<div style="display: flex; justify-content: space-between; align-items: center; width: 100%; margin-top: 30px;">
  <img src="www/vibriowatch_logo.png" style="width:350px; float: right; margin-left: 20px;" onerror="this.style.display='none'"/>
</div>

---

# Executive Summary

```{r quick-summary, results='asis'}
# process metadata & other data files: prepare_metadata_for_report function (same as in level 1 report) adds lowercase aliases for key columns without calling clean_names function, which would mess up the uppercase names that utils functions rely on.
df_metadata <- params$metadata %>%
  prepare_metadata_for_report() %>%
  add_parsed_dates()


tree_metadata = params$tree_metadata %>%
  clean_names()

df_typing = params$sample_data$value$typing %>%
  clean_names()


amr <- params$sample_data$value$amr %>%
  clean_names()
drop_cols <- intersect(c("genome_id", "version", "library_version"), names(amr))
if (length(drop_cols) > 0) amr <- amr[, !names(amr) %in% drop_cols, drop = FALSE]


vir = params$sample_data$value$vir


snp_matrix = params$sample_data$value$snp_matrix


all_samples_count <- nrow(df_metadata)


# only set isolate_count if it wasnt already defined by Phase 1 filtering - (this handles edge cases where df_stats might not exist).
if (!exists("isolate_count") || is.null(isolate_count)) {
  isolate_count <- all_samples_count
}


# date range.
date_range <- create_date_range_summary(df_metadata)


# make location text.
if (all(c("latitude", "longitude") %in% names(df_metadata))) {
  # get unique coordinate pairs.
  unique_coords <- df_metadata %>%
    filter(!is.na(latitude) & !is.na(longitude)) %>%
    distinct(latitude, longitude)
  n_unique_locations <- nrow(unique_coords)
  # try to determine country from isolation column.
  if ("isolation" %in% names(df_metadata)) {
    # extract unique locations.
    locations <- unique(df_metadata$isolation[!is.na(df_metadata$isolation)])
    # country detection - looks for common patterns here - this assumes format like "City, Country" or just "Country".
    countries <- unique(sapply(locations, function(loc) {
      parts <- strsplit(loc, ",")[[1]]
      trimws(parts[length(parts)])  # take the last part as country.
    }))
    if (length(countries) == 1) {
      location_text <- paste0(all_samples_count, " isolates were isolated from ", 
                             n_unique_locations, " unique location", 
                             ifelse(n_unique_locations > 1, "s", ""), 
                             " from ", date_range, 
                             ". See the map below for the geographic distribution")
    } else if (length(countries) <= 3) {
      country_list <- paste(countries, collapse = ", ")
      location_text <- paste0(all_samples_count, " isolates were isolated from ", 
                             n_unique_locations, " unique locations ", 
                             " from ", date_range,
                             ". See the map below for the geographic distribution")
    } else {
      location_text <- paste0(all_samples_count, " isolates were isolated from ", 
                             n_unique_locations, " unique locations ", 
                             " from ", date_range,
                             ". See the map below for the geographic distribution")
    }
  } else {
    location_text <- paste0(all_samples_count, " isolates were isolated from ", 
                           n_unique_locations, " unique location", 
                           ifelse(n_unique_locations > 1, "s", ""),
                           " from ", date_range,
                           ". See the map below for the geographic distribution")
  }
} else {
  # if theres no coordinates avail - fallback 2.
  if ("isolation" %in% names(df_metadata)) {
    regions <- unique(df_metadata$isolation[!is.na(df_metadata$isolation)])
    n_regions <- length(regions)
    location_text <- paste0(all_samples_count, " isolates were collected from ", 
                           n_regions, " location", 
                           ifelse(n_regions > 1, "s", ""),
                           " from ", date_range,
                           " (geographic coordinates not available for mapping)")
  } else {
    location_text <- paste0(all_samples_count, " isolates were analysed from ", date_range)
  }
}


cat('<div class="summary-box">')
cat(paste0('<p>This report provides a genomic overview of current *Vibrio cholerae* isolates. <b>', location_text, '</b>.', missing_metadata_sentence(df_metadata, has_timeline = FALSE), '</p>'))
cat('<p>The goal of this report is to accurately and effectively summarise all data generated from Pathogenwatch analyses, and to critically inform leading public health scientists, senior bioinformaticians, and laboratory directors about the current genomic trends in cholera outbreaks - including lineage information, AMR and virulence characteristics. **According to the Global Task Force on Cholera Control (GTFCC), cholera is defined as a disease caused by toxigenic *Vibrio cholerae* O1 or O139, carrying the ctxAB genes encoding the cholera toxin (CT), linked to the seventh pandemic lineage or any lineage that might emerge with similar properties** [1][2].</p>')
cat('<p>Pathogenwatch (last tested on v96) is a genomic surveillance platform that enables rapid analysis and visualisation of bacterial pathogen genomes. It helps public health labs, researchers, and epidemiologists monitor disease outbreaks by providing tools for identifying lineages, tracking antimicrobial resistance (AMR), and comparing isolates with global datasets and closest relatives. Many of the descriptions provided within this report derive from the Pathogenwatch website. Find out more here - <a href="https://cgps.gitbook.io/pathogenwatch" target="_blank">Pathogenwatch</a></p>')
cat('<p>Vibriowatch is a project supporting the genomic surveillance of *Vibrio cholerae*. It has produced a curated dataset of 6,014 *V. cholerae* genomes and their associated metadata, collected between 1916 and 2023, which is available within Pathogenwatch to place newly analysed isolates in their genomic context. For detailed instructions on how to analyse your *V. cholerae* genomic data on Pathogenwatch, please visit <a href="https://vibriowatch.readthedocs.io/en/latest/vibriogenomes.html#" target="_blank">Vibriowatch</a>. Additionally, if you would like to learn more about cholera genomics, please visit <a href="https://cholerabook.readthedocs.io/en/latest/" target="_blank">CholeraBook</a>.</p>')
cat('</div>')
```

---

# Summary of Key Genomic Findings

```{r auto-summary, results='asis', echo=FALSE, warning=FALSE, message=FALSE}
tryCatch({
  # helper functions here for proper grammar / pluralisation.
  pluralise_isolate <- function(count) {
    if (count == 1) "isolate" else "isolates"
  }
  verb_is_are <- function(count) {
    if (count == 1) "is" else "are"
  }
  # LINEAGE SUMMARY.
  if (!is.null(df_typing) && "vc" %in% names(df_typing)) {
    # clean the data first - remove any NAs / empty values.
    lineage_data <- df_typing %>% 
      filter(!is.na(vc) & vc != "" & vc != "NA") %>%
      count(vc) %>%
      arrange(desc(n))
    lineage_total <- sum(lineage_data$n)
    # initialise counters for different cluster types.
    standard_7pet <- 0
    concatenated_clusters <- list()
    novel_clusters <- list()
    other_clusters <- list()
    # analyse each cluster type.
    for (i in 1:nrow(lineage_data)) {
      cluster_id <- as.character(lineage_data$vc[i])
      count <- lineage_data$n[i]
      if (cluster_id == "1") {
        # standard 7PET cluster.
        standard_7pet <- count
      } else if (grepl("_", cluster_id)) {
        # this is a concatenated/merged cluster - check if it contains "1".
        cluster_parts <- unlist(strsplit(cluster_id, "_"))
        if ("1" %in% cluster_parts) {
          # concatenated/merged cluster containing "1" - potential 7PET with quality issues.
          concatenated_clusters[[cluster_id]] <- count
        } else {
          # concatenated/merged cluster not containing "1" - non-7PET with multiple assignments.
          other_clusters[[cluster_id]] <- count
        }
      } else {
        # check if its a novel cluster (high numbers greater or equal to 1870 typically indicate novel lineages).
        cluster_num <- suppressWarnings(as.numeric(cluster_id))
        if (!is.na(cluster_num) && cluster_num >= 1870) {
          # novel cluster - could still be 7PET but needs supporting evidence.
          novel_clusters[[cluster_id]] <- count
        } else {
          # regular non-7PET cluster.
          other_clusters[[cluster_id]] <- count
        }
      }
    }
    # build the summary sentence.
    summary_parts <- c()
    # add standard 7PET if present.
    if (standard_7pet > 0) {
      summary_parts <- c(summary_parts, 
                        paste0(standard_7pet, " ", pluralise_isolate(standard_7pet), " ", 
                              verb_is_are(standard_7pet), " PopPUNK cluster 1 (7PET)"))
    }
    # add concatenated/merged clusters, if present.
    if (length(concatenated_clusters) > 0) {
      # group concatenated/merged clusters.
      concat_cluster_names <- names(concatenated_clusters)
      total_concat <- sum(unlist(concatenated_clusters))
      # create shortened description for multiple concatenated/merged clusters.
      if (length(concat_cluster_names) > 2) {
        # show first two & indicate there are more...
        display_names <- paste0(head(concat_cluster_names, 2), collapse = ", ")
        display_names <- paste0(display_names, "...")
      } else {
        display_names <- paste0(concat_cluster_names, collapse = ", ")
      }
      summary_parts <- c(summary_parts,
                        paste0(total_concat, " ", pluralise_isolate(total_concat), " ", 
                              verb_is_are(total_concat), " merged PopPUNK clusters (", 
                              display_names, ")"))
    }
    # adding novel clusters if theyre present.  
    if (length(novel_clusters) > 0) {
      total_novel <- sum(unlist(novel_clusters))
      novel_cluster_names <- names(novel_clusters)
      # handle multiple novel clusters.
      if (length(novel_cluster_names) == 1) {
        cluster_desc <- paste0("PopPUNK cluster ", novel_cluster_names[1])
      } else {
        cluster_desc <- paste0("novel lineages (clusters ", 
                              paste(novel_cluster_names, collapse = ", "), ")")
      }
      summary_parts <- c(summary_parts,
                        paste0(total_novel, " ", pluralise_isolate(total_novel), 
                              " represent ", cluster_desc))
    }
    # adding other non-7PET clusters, if present and worth mentioning.
    if (length(other_clusters) > 0) {
      total_other <- sum(unlist(other_clusters))
      # we will only mention if they represent a significant portion.
      if (total_other > 1 || (total_other == lineage_total)) {
        other_cluster_names <- names(other_clusters)
        if (length(other_cluster_names) == 1) {
          cluster_desc <- paste0("PopPUNK cluster ", other_cluster_names[1])
        } else {
          cluster_desc <- paste0("non-7PET PopPUNK clusters (", 
                                paste(head(other_cluster_names, 3), collapse = ", "),
                                if(length(other_cluster_names) > 3) "..." else "", ")")
        }
        summary_parts <- c(summary_parts,
                          paste0(total_other, " ", pluralise_isolate(total_other), " ", 
                                verb_is_are(total_other), " ", cluster_desc))
      }
    }
    # construct final sentence.
    if (length(summary_parts) == 0) {
      lineage_sentence <- "No valid PopPUNK cluster assignments found."
    } else if (length(summary_parts) == 1) {
      lineage_sentence <- paste0("PopPUNK analysis showed that: ", summary_parts[1], ".")
    } else if (length(summary_parts) == 2) {
      lineage_sentence <- paste0("PopPUNK analysis showed that: ", summary_parts[1], 
                                " and ", summary_parts[2], ".")
    } else {
        # 3 or more parts - use commas and final "and".
      first_parts <- paste(head(summary_parts, -1), collapse = ", ")
      last_part <- tail(summary_parts, 1)
      lineage_sentence <- paste0("PopPUNK analysis showed that: ", first_parts, 
                                ", and ", last_part, ".")
    }
    # add interpretive guidance if we have concatenated/merged or novel clusters.
    has_quality_concerns <- (length(concatenated_clusters) > 0 || length(novel_clusters) > 0)
    if (has_quality_concerns) {
      lineage_sentence <- paste0(lineage_sentence, 
        " It is important to note that merged or novel PopPUNK clusters may still be the 7PET lineage. Later in the report, we evaluate all supporting evidence which may indicate whether these cases are likely to be 7PET lineage.")
    }
    # add pandemic potential alert for definitive cases!
    if (standard_7pet > 0) {
      lineage_sentence <- paste(lineage_sentence, 
                               "\n\n**Note:** Lineage with epidemic potential - 7PET - detected ⚠️")
    }
  } else {
    lineage_sentence <- "No PopPUNK data available."
  }
  # KEY SUBLINEAGE SUMMARY (Geno7PET). important to note that this is only produced when the dataset contains VC1 (7PET) isolates that were given a sublineage - old typing exports have no sublineage column at all. Counts come from summarise_geno7pet_sublineages function in utils.R, the same function the Sublineage Analysis and GTFCC sections below use, so the three CANT report different numbers.
  sublineage_summary <- summarise_geno7pet_sublineages(df_typing)
  sublineage_sentence <- NULL
  if (sublineage_summary$n_vc1 > 0 && sublineage_summary$n_assigned > 0) {
    sublineage_sentence <- paste0(
      "Geno7PET sublineage typing of the PopPUNK cluster VC1 (7PET) isolates showed that: ",
      geno7pet_sublineage_list_text(sublineage_summary$counts), "."
    )
    if (sublineage_summary$n_unclassifiable > 0) {
      sublineage_sentence <- paste0(
        sublineage_sentence,
        if (sublineage_summary$n_unclassifiable == 1) {
          " Geno7PET could not assign a sublineage to a further VC1 isolate, which is reported as unclassifiable."
        } else {
          paste0(" Geno7PET could not assign a sublineage to a further ", sublineage_summary$n_unclassifiable,
                 " VC1 isolates, which are reported as unclassifiable.")
        }
      )
    }
    if (sublineage_summary$n_undetermined > 0) {
      sublineage_sentence <- paste0(
        sublineage_sentence,
        if (sublineage_summary$n_undetermined == 1) {
          " A further isolate whose PopPUNK cluster assignment was not directly PopPUNK cluster 1 (7PET) is also reported as unclassifiable, as the sublineage is only determined for PopPUNK cluster 1 isolates."
        } else {
          paste0(" A further ", sublineage_summary$n_undetermined,
                 " isolates whose PopPUNK cluster assignments were not directly PopPUNK cluster 1 (7PET) are also reported as unclassifiable, as the sublineage is only determined for PopPUNK cluster 1 isolates.")
        }
      )
    }
  }
  # AMR SUMMARY - genotype (Pathogenwatch-predicted) only, across the frontline 3 antibiotics, same as the Frontline AMR Score elsewhere
  # in this report. doesnt use phenotype (lab-observed) data, even where the private metadata supplies it.
  if (!is.null(amr)) {
    data_source <- "genotypically"
    resistance_descriptions <- c()
    # get antibiotic columns in amr data (excluding metadata columns).
    skip_cols <- c("genome_name", "genome_id", "name", "id", "version", "library_version",
                   "Genome.Name", "Genome Name", "Genome.ID", "Genome ID", "ID",
                   "Version", "Library.Version", "Library Version")
    amr_cols <- names(amr)[!tolower(names(amr)) %in% tolower(skip_cols)]
    # now count resistant and intermediate isolates per antibiotic.
    resistance_summary <- data.frame(
      antibiotic = character(),
      resistant = numeric(),
      intermediate = numeric(),
      stringsAsFactors = FALSE
    )
    for(col in amr_cols) {
      if(col %in% names(amr)) {
        resistant_count <- sum(toupper(amr[[col]]) == "RESISTANT", na.rm = TRUE)
        intermediate_count <- sum(toupper(amr[[col]]) == "INTERMEDIATE", na.rm = TRUE)
        # only include antibiotics that show some resistance or intermediate.
        if(resistant_count > 0 || intermediate_count > 0) {
          resistance_summary <- rbind(resistance_summary,
                                    data.frame(antibiotic = col,
                                             resistant = resistant_count,
                                             intermediate = intermediate_count))
        }
      }
    }
    # focus on the 3 WHO & GTFCC recommended frontline antibiotics:
    key_antibiotics <- c("ciprofloxacin", "azithromycin", "doxycycline")
    # mapping to handle different ways of naming.
    antibiotic_mapping <- list(
      "doxycycline" = c("doxycycline", "doxy", "dox", "doxt", "Doxycycline"),
      "azithromycin" = c("azithromycin", "azithro", "azm", "Azithromycin"),
      "ciprofloxacin" = c("ciprofloxacin", "cipro", "cip", "cipr", "Ciprofloxacin")
    )
    # find matches for each key antibiotic.
    key_resistance_data <- list()
    for(key_antibiotic in key_antibiotics) {
      # look for exact matches first.
      exact_match <- resistance_summary[tolower(resistance_summary$antibiotic) == key_antibiotic, ]
      if(nrow(exact_match) > 0) {
        key_resistance_data[[key_antibiotic]] <- exact_match[1, ]
      } else {
        # look for partial matches using mapping.
        possible_names <- antibiotic_mapping[[key_antibiotic]]
        found_match <- FALSE
        for(possible_name in possible_names) {
          partial_match <- resistance_summary[grepl(possible_name, tolower(resistance_summary$antibiotic)), ]
          if(nrow(partial_match) > 0) {
            key_resistance_data[[key_antibiotic]] <- partial_match[1, ]
            found_match <- TRUE
            break
          }
        }
        # if no match is found, make a 0 entry.
        if(!found_match) {
          key_resistance_data[[key_antibiotic]] <- data.frame(
            antibiotic = key_antibiotic,
            resistant = 0,
            intermediate = 0,
            stringsAsFactors = FALSE
          )
        }
      }
    }
    # build resistance descriptions w/ proper grammar.
    for(antibiotic in key_antibiotics) {
      if(antibiotic %in% names(key_resistance_data)) {
        data_row <- key_resistance_data[[antibiotic]]
        # ONLY include this antibiotic if it has actual resistance or intermediate resistance.
        if(data_row$resistant > 0 || data_row$intermediate > 0) {
          # format the description w/ proper grammar.
          resistant_text <- paste0(data_row$resistant, " ", pluralise_isolate(data_row$resistant), " resistant")
          intermediate_text <- paste0(data_row$intermediate, " ", pluralise_isolate(data_row$intermediate), " partially resistant")
          description <- paste0(antibiotic, " (", resistant_text, ", ", intermediate_text, ")")
          resistance_descriptions <- c(resistance_descriptions, description)
        }
      }
    }
    # build the final AMR summary sentence.
    if(length(resistance_descriptions) > 0) {
      if(length(resistance_descriptions) == 1) {
        resist_text <- resistance_descriptions[1]
      } else if(length(resistance_descriptions) == 2) {
        resist_text <- paste(resistance_descriptions, collapse = ", ")
      } else {
        resist_text <- paste0(paste(head(resistance_descriptions, -1), collapse = ", "),
                             ", ", tail(resistance_descriptions, 1))
      }
      amr_sentence <- paste0("Among the 3 GTFCC-recommended frontline antibiotics for cholera (doxycycline, azithromycin, and ciprofloxacin) - the same 3 antibiotics that make up the Frontline AMR Score - resistance and/or partial resistance was predicted ", data_source, " for: ", resist_text, ".")
    } else {
      # NO resistance detected to any of the three key antibiotics.
      amr_sentence <- paste0("No resistance predicted ", data_source, " among the 3 GTFCC-recommended frontline antibiotics for cholera (doxycycline, azithromycin, and ciprofloxacin).")
    }
  } else {
    amr_sentence <- "No AMR data available."
  }
  # VIRULENCE SUMMARY.
  if (!is.null(vir)) {
    # check for key virulence genes.
    key_genes <- c("ctxA", "ctxB", "VPI-1 genomic island", "TCP cluster")
    vir_summary <- list()
    for(gene in key_genes) {
      if(gene %in% names(vir)) {
        present <- sum(vir[[gene]] == "Present", na.rm = TRUE)
        incomplete <- sum(vir[[gene]] == "Incomplete", na.rm = TRUE)
        not_found <- sum(vir[[gene]] == "Not found", na.rm = TRUE)
        parts <- c()
        if(present > 0) parts <- c(parts, paste("Present in", present, pluralise_isolate(present)))
        if(incomplete > 0) parts <- c(parts, paste("Incomplete in", incomplete, pluralise_isolate(incomplete)))
        if(not_found > 0) parts <- c(parts, paste("Not found in", not_found, pluralise_isolate(not_found)))
        if(length(parts) > 0) {
          # italicise gene names only, not cluster/island names.
          gene_label <- if (gene %in% c("ctxA", "ctxB")) paste0("*", gene, "*") else gene
          vir_summary[[gene]] <- paste0(gene_label, ": ", paste(parts, collapse = ", "))
        }
      }
    }
    if(length(vir_summary) > 0) {
      vir_sentence <- paste(unlist(vir_summary), collapse = "; ")
    } else {
      vir_sentence <- "No key virulence factors detected."
    }
  } else {
    vir_sentence <- "No virulence data available."
  }
  # SEQUENCE TYPE (MLST) SUMMARY.
  if (!is.null(df_typing)) {
    # check for ST column (could be named 'st', 'ST', 'sequence_type', etc).
    st_col <- NULL
    possible_st_cols <- c("MLST ST (O1/O139 (PubMLST))", "mlst_st_o1_o139_pub_mlst",
                          "mlst_st", "ST", "st", "sequence_type")
    for (col in possible_st_cols) {
      if (col %in% names(df_typing)) {
        st_col <- col
        break
      }
    }
    if (!is.null(st_col)) {
      # get ST data & clean it.
      st_data <- df_typing[[st_col]]
      st_data_clean <- st_data[!is.na(st_data) & st_data != "" & st_data != "-" & st_data != "NA"]
      if (length(st_data_clean) > 0) {
        st_counts <- table(st_data_clean)
        st_total <- sum(st_counts)
        # check for key pandemic STs (handle both numeric & character).
        pandemic_sts <- c("69", "515", "ST69", "ST515")  # include BOTH formats.
        # sort by frequency.
        st_counts <- sort(st_counts, decreasing = TRUE)
        if (length(st_counts) == 1) {
          st_name <- names(st_counts)[1]
          # clean ST name (remove "ST" prefix if its present).
          clean_st_name <- gsub("^ST", "", st_name, ignore.case = TRUE)
          # check if its a pandemic ST.
          is_pandemic <- any(sapply(pandemic_sts, function(pst) {
            grepl(paste0("^", gsub("ST", "", pst, ignore.case = TRUE), "$"), clean_st_name, ignore.case = TRUE)
          }))
          st_sentence <- paste0("All ", st_total, " ", pluralise_isolate(st_total), " belong to sequence type ST", clean_st_name, ".")
          if (is_pandemic) {
            st_sentence <- paste(st_sentence, "\n\n**Note:** 7PET-associated sequence type detected (ST69/ST515) ⚠️")
          }
        } else {
            # multiple STs found.
          top_sts <- head(st_counts, 3)  # shows top 3 STs.
          st_fragments <- sapply(names(top_sts), function(st) {
            clean_st <- gsub("^ST", "", st, ignore.case = TRUE)
            count <- top_sts[st]
            # check if this ST is pandemic-associated.
            is_pandemic <- any(sapply(pandemic_sts, function(pst) {
              grepl(paste0("^", gsub("ST", "", pst, ignore.case = TRUE), "$"), clean_st, ignore.case = TRUE)
            }))
            if (is_pandemic) {
              return(paste0(count, " ", pluralise_isolate(count), " ", verb_is_are(count), " ST", clean_st, " (7PET-associated)"))
            } else {
              return(paste0(count, " ", pluralise_isolate(count), " ", verb_is_are(count), " ST", clean_st))
            }
          })
          if (length(st_counts) > 3) {
            other_count <- sum(st_counts[4:length(st_counts)])
            st_fragments <- c(st_fragments, paste0(other_count, " ", pluralise_isolate(other_count), " belong to other STs"))
          }
          st_sentence <- paste0("MLST analysis of ", st_total, " ", pluralise_isolate(st_total), " revealed: ", 
                               paste(st_fragments, collapse = "; "), ".")
          # check if theres any pandemic STs present.
          has_pandemic_st <- any(sapply(pandemic_sts, function(pst) {
            clean_pst <- gsub("^ST", "", pst, ignore.case = TRUE)
            any(sapply(names(st_counts), function(st) {
              clean_st <- gsub("^ST", "", st, ignore.case = TRUE)
              grepl(paste0("^", clean_pst, "$"), clean_st, ignore.case = TRUE)
            }))
          }))
          if (has_pandemic_st) {
            st_sentence <- paste(st_sentence, "\n\n**Note:** 7PET-associated sequence types detected ⚠️")
          }
        }
        # add a note about unassigned STs, if present.
        total_isolates <- nrow(df_typing)
        unassigned_count <- total_isolates - st_total
        if (unassigned_count > 0) {
          st_sentence <- paste0(st_sentence, " Additionally, ", unassigned_count, 
                               " ", pluralise_isolate(unassigned_count), 
                               " could not be assigned a sequence type.")
        }
      } else {
        st_sentence <- "No valid sequence type assignments available."
      }
    } else {
      st_sentence <- "Sequence type data not found in MLST results."
    }
  } else {
    st_sentence <- "No MLST/sequence type data available."
  }
  # SEROGROUP SUMMARY.
  if (!is.null(df_typing) && "v_cholerae_serogroup" %in% names(df_typing)) {
    serogroup_counts <- df_typing %>% count(v_cholerae_serogroup)
    serogroup_total <- sum(serogroup_counts$n)
    if (nrow(serogroup_counts) == 1) {
      sero_n <- serogroup_counts$n[1]
      sero_name <- serogroup_counts$v_cholerae_serogroup[1]
      serogroup_sentence <- paste0("All ", sero_n, " ", pluralise_isolate(sero_n), 
                                   " ", verb_is_are(sero_n), " predicted to belong to serogroup ", 
                                   sero_name, ".")
    } else {
      serogroup_fragments <- sapply(1:nrow(serogroup_counts), function(i) {
        n <- serogroup_counts$n[i]
        sero <- serogroup_counts$v_cholerae_serogroup[i]
        paste0(n, " ", pluralise_isolate(n), " ", verb_is_are(n), 
               " predicted to be serogroup ", sero)
      })
      
      if (length(serogroup_fragments) == 2) {
        serogroup_sentence <- paste0("Serogroup analysis showed that ", 
                                    paste(serogroup_fragments, collapse = ", and "), ".")
      } else {
        serogroup_sentence <- paste0("Serogroup analysis showed that ", 
                                    paste(head(serogroup_fragments, -1), collapse = ", "), 
                                    ", and ", tail(serogroup_fragments, 1), ".")
      }
    }
    # add an epidemic potential note.
    epidemic_serogroups <- c("O1", "O139")
    has_epidemic_potential <- any(df_typing$v_cholerae_serogroup %in% epidemic_serogroups)
    if (has_epidemic_potential) {
      serogroup_sentence <- paste(serogroup_sentence, "\n\n**Note:** Epidemic-associated serogroups detected (O1/O139) ⚠️")
    }
  } else {
    serogroup_sentence <- "No serogroup data available."
  }
  # PLASMID SUMMARY
  plasmid_sentence <- "No plasmid data available."
  # check if we have inctyper data.
  if (!is.null(params$sample_data$value$df_inctyper)) {
    df_inctyper <- params$sample_data$value$df_inctyper
    # handle the case where inctyper data exists but may be empty.
    if (nrow(df_inctyper) > 0) {
      tryCatch({
        # clean data.
        df_inctyper_clean <- df_inctyper %>% clean_names()
        # check if we have the required columns.
        if ("inc_match" %in% names(df_inctyper_clean) && "genome_name" %in% names(df_inctyper_clean)) {
          # count unique plasmids per isolate.
          plasmid_summary <- df_inctyper_clean %>%
            filter(!is.na(inc_match) & inc_match != "" & inc_match != "No") %>%
            group_by(genome_name) %>%
            summarise(
              plasmid_types = paste(unique(inc_match), collapse = ", "),
              plasmid_count = n_distinct(inc_match),
              .groups = "drop"
            )
          if (nrow(plasmid_summary) > 0) {
            # count how many isolates have plasmids.
            isolates_with_plasmids <- nrow(plasmid_summary)
            total_isolates <- isolate_count  
            # get unique plasmid types across all isolates.
            all_plasmid_types <- df_inctyper_clean %>%
              filter(!is.na(inc_match) & inc_match != "" & inc_match != "No") %>%
              count(inc_match, sort = TRUE)
            if (nrow(all_plasmid_types) > 0) {
              # create summary of most common plasmids.
              top_plasmids <- all_plasmid_types %>%
                slice_head(n = 5) %>%   # top 5 most common.
                mutate(description = paste0(inc_match, " (", n, " isolates)"))
              plasmid_details <- paste(top_plasmids$description, collapse = ", ")
              if (nrow(all_plasmid_types) > 5) {
                remaining_count <- nrow(all_plasmid_types) - 5
                plasmid_details <- paste0(plasmid_details, ", and ", remaining_count, " other plasmid types")
              }
              plasmid_sentence <- glue("Plasmid sequences detected in {isolates_with_plasmids} of {total_isolates} isolates ({format_pct_value(isolates_with_plasmids/total_isolates*100)}%). Plasmid types identified: {plasmid_details}.")
            } else {
              plasmid_sentence <- glue("Plasmid sequences detected in {isolates_with_plasmids} of {total_isolates} isolates, but plasmid types could not be determined.")
            }
          } else {
            plasmid_sentence <- "No plasmid sequences detected in any isolates."
          }
        } else {
          # check for alternative column names.
          if ("group" %in% names(df_inctyper_clean) || "match_id" %in% names(df_inctyper_clean)) {
            plasmid_column <- if ("group" %in% names(df_inctyper_clean)) "group" else "match_id"
            name_column <- if ("genome_name" %in% names(df_inctyper_clean)) "genome_name" else names(df_inctyper_clean)[1]
            plasmid_summary <- df_inctyper_clean %>%
              filter(!is.na(.data[[plasmid_column]]) & .data[[plasmid_column]] != "" & .data[[plasmid_column]] != "No") %>%
              count(.data[[plasmid_column]], sort = TRUE)
            if (nrow(plasmid_summary) > 0) {
              isolates_with_plasmids <- length(unique(df_inctyper_clean[[name_column]]))
              plasmid_types <- paste(head(plasmid_summary[[plasmid_column]], 3), collapse = ", ")
              plasmid_sentence <- glue("Plasmids detected in {isolates_with_plasmids} isolates. Main types: {plasmid_types}.")
            } else {
              plasmid_sentence <- "No plasmids detected in any isolates."
            }
          } else {
            plasmid_sentence <- "Plasmid data format not recognised."
          }
        }
      }, error = function(e) {
        plasmid_sentence <- "Error processing plasmid data."
        message("Error in plasmid processing: ", e$message)
      })
    } else {
      plasmid_sentence <- "No plasmids detected in any isolates."
    }
  } else {
    plasmid_sentence <- "No plasmids detected in any isolates."
  }
  # GENETIC DIVERSITY ANALYSIS
  if (!is.null(snp_matrix)) {
    # convert SNP data to a proper matrix format if its a data frame.
    if (is.data.frame(snp_matrix) && ncol(snp_matrix) > 1) {
      snp_values <- as.matrix(snp_matrix[, -1])
    } else {
      snp_values <- snp_matrix
    }
    # check that we have a proper matrix w/ multiple isolates.
    if (is.matrix(snp_values) && nrow(snp_values) > 1) {
      # extract LOWER triangle to avoid counting pairs twice (since A-B = B-A).
      snp_values[upper.tri(snp_values, diag = TRUE)] <- NA
      snp_vec <- as.vector(snp_values)[!is.na(as.vector(snp_values))]
      # ONLY continue if we have actual SNP distance values.
      if (length(snp_vec) > 0) {
        # calculate basic stats we need.
        total_pairs <- length(snp_vec)
        min_distance <- min(snp_vec, na.rm = TRUE)
        max_distance <- max(snp_vec, na.rm = TRUE)
        median_distance <- median(snp_vec, na.rm = TRUE)
        # use interquartile range (IQR) instead of full range - more robust to outliers!
        q25 <- quantile(snp_vec, 0.25, na.rm = TRUE)
        q75 <- quantile(snp_vec, 0.75, na.rm = TRUE)
        # figure out how many isolates were dealing with from the matrix dimensions.
        total_isolates <- nrow(snp_values)
        # determine genetic diversity level based on median.
        if (median_distance <= 2) {
          diversity_level <- "very low (median ≤ 2 SNPs)"
        } else if (median_distance <= 5) {
          diversity_level <- "low (median ≤ 5 SNPs)"
        } else if (median_distance <= 20) {
          diversity_level <- "moderate (median ≤ 20 SNPs)"
        } else if (median_distance <= 50) {
          diversity_level <- "high (median ≤ 50 SNPs)"
        } else {
          diversity_level <- "very high (median > 50 SNPs)"
        }
        # count pairs in different genetic relationship categories for context.
        identical_pairs <- sum(snp_vec == 0, na.rm = TRUE)
        very_close_pairs <- sum(snp_vec >= 1 & snp_vec <= 2, na.rm = TRUE) # Very closely related.
        close_pairs <- sum(snp_vec >= 3 & snp_vec <= 5, na.rm = TRUE)     # Closely related.
        related_pairs <- sum(snp_vec >= 6 & snp_vec <= 20, na.rm = TRUE)  # Related.
        # check if weve evidence of closely related isolates.
        closely_related_evidence <- (identical_pairs + very_close_pairs + close_pairs) > 0
        # building the main diversity sentence using IQR (Inter-quartile Range - 25%-75%) instead of min-max.
        snp_sentence <- paste0(
          "**Genetic Diversity Analysis:** SNP difference analysis between ", 
          total_isolates, " ", pluralise_isolate(total_isolates), 
          " revealed ", diversity_level, " genetic diversity, with typical SNP differences of ", 
          format_snp_count(q25), "-", format_snp_count(q75), " SNPs (IQR; median: ", format_snp_count(median_distance), " SNPs)"
        )
        # adding genetic relationship context if weve found closely-related pairs.
        if (closely_related_evidence) {
          # calculate percentage of isolate pairs that are closely related.
          total_close_pairs <- identical_pairs + very_close_pairs + close_pairs
          total_possible_pairs <- (total_isolates * (total_isolates - 1)) / 2
          close_percentage <- round((total_close_pairs / total_possible_pairs) * 100, 1)
          # describe overall pattern with appropriate language based on %.
          if (close_percentage >= 80) {
            relationship_context <- paste0("and most ", pluralise_isolate(total_isolates), 
                  " being very closely genetically related (", format_pct_value(close_percentage), 
                  "% of isolate pairs are ≤ 5 SNPs apart)")
          } else if (close_percentage >= 50) {
            relationship_context <- paste0("and many ", pluralise_isolate(total_isolates), 
                  " showing close genetic relationships (", format_pct_value(close_percentage), 
                  "% of isolate pairs are ≤ 5 SNPs apart)")
          } else if (close_percentage >= 25) {
            relationship_context <- paste0("and some ", pluralise_isolate(total_isolates), 
                  " showing close genetic relationships (", format_pct_value(close_percentage), 
                  "% of isolate pairs are ≤ 5 SNPs apart)")
          } else if (close_percentage >= 10) {
            relationship_context <- paste0("and a few ", pluralise_isolate(total_isolates), 
                  " showing close genetic relationships (", format_pct_value(close_percentage), 
                  "% of isolate pairs are ≤ 5 SNPs apart)")
          } else {
            relationship_context <- paste0("and minimal close genetic relationships detected (", format_pct_value(close_percentage), 
                  "% of isolate pairs are ≤ 5 SNPs apart)")
          }
          # combine main sentence w/ the relationship context.
          snp_sentence <- paste0(snp_sentence, ", ", relationship_context)
        }
        # add final full-stop
        snp_sentence <- paste0(snp_sentence, ".")
        # for compatibility w/ existing code, keeping these variables intact.
      } else {
        # no valid SNP data detected in the matrix.
        snp_sentence <- "**Genetic Diversity Analysis:** Insufficient SNP data for genetic diversity calculation."
      }
    } else {
      # not enough isolates for meaningful comparison.
      snp_sentence <- "**Genetic Diversity Analysis:** Insufficient isolates for pairwise SNP comparison."
    }
  } else {
    # no SNP matrix data available at all.
    snp_sentence <- "**Genetic Diversity Analysis:** SNP distance data not available."
  }
  # OUTPUT SUMMARY BOX:
  # build the whole box body before opening the div - if anything here fails the error handler below emits a complete box of its own, whereas failing part-way through an already-open div leaves it unclosed and swallows the rest of the report.
  summary_body <- paste0(
    "> **Key Lineage Summary:** ", lineage_sentence, "\n\n",
    if (!is.null(sublineage_sentence)) paste0("> **Key Sublineage Summary:** ", sublineage_sentence, "\n\n") else "",
    "> **Key Virulence Factor Summary:** ", vir_sentence, "\n\n",
    "> **Key Sequence Type Summary:** ", st_sentence, "\n\n",
    "> **Key Serogroup Summary:** ", serogroup_sentence, "\n\n",
    "> **Frontline AMR Summary:** ", amr_sentence, "\n\n",
    "> **Plasmid Analysis:** ", plasmid_sentence, "\n\n",
    "> ", snp_sentence, "\n\n"
  )
  cat('<div class="summary-box">')
  cat('<h4 class="alert-heading">Key Genomic Findings</h4>')
  cat(summary_body)
  cat('</div>')
}, error = function(e) {
  # fallback summary if theres any error.
  cat('<div class="summary-box">')
  cat('<h4 class="alert-heading">Key Genomic Findings</h4>')
  cat('<p>An error occurred while generating the automated summary. Please check the individual sections for specific findings.</p>')
  cat('</div>')
  # debugging message.
  message("Error in auto-summary chunk: ", e$message)
})
```

```{r tabular-summary, echo=FALSE, message=FALSE, warning=FALSE, results='asis'}
# function to generate summary table directly into the report:
generate_report_summary_table <- function(params) {
  # create a values list similar to the one in the app.R file.
  values <- list(
    df_metadata = params$metadata,
    tree = params$tree_data,
    tree_metadata = params$tree_metadata,
    df_typing = params$sample_data$value$typing,
    amr = params$sample_data$value$amr,
    vir = params$sample_data$value$vir,
    snp_matrix = params$sample_data$value$snp_matrix,
    df_stats = params$sample_data$value$df_stats,
    df_mlst = params$sample_data$value$df_mlst,
    score_matrix = params$sample_data$value$score_matrix,
    amr_genes = params$sample_data$value$amr_genes,
    snp_data = params$sample_data$value$snp_data,
    df_inctyper = params$sample_data$value$df_inctyper
  )
  # call the same function used in app.R again.
  return(generate_tabular_summary(values))
}


# generate summary table:
tryCatch({
  summary_table <- generate_report_summary_table(params)
  if (!is.null(summary_table) && nrow(summary_table) > 0) {
    cat("## Genomic Summary Table\n\n")
    cat("> This table provides a genomic overview of all isolates, integrating key information from metadata, typing, AMR profiles, virulence factors, and assembly statistics. You can use the buttons to download the data in your preferred format. This table can be later merged with epidemiological data to complete metadata for each isolate. This table can also be generated and downloaded in-app.\n\n")
    # create a DT datatable w/ export buttons.
    summary_dt <- DT::datatable(
      summary_table,
      options = list(
        pageLength = 10, 
        scrollX = TRUE,
        autoWidth = TRUE,
        dom = 'Bfrtip',
        buttons = c('copy', 'csv', 'excel'),
        columnDefs = list(list(
          targets = "_all",
          render = JS("function(data, type, row) { return data == null ? 'NA' : data; }")
        ))
      ),
      rownames = FALSE,
      caption = 'Integrated Genomic Summary',
      extensions = 'Buttons'
    )
    # wrap in a collapsible panel similar to other tables in level 2 report below.
    htmltools::browsable(
      htmltools::tagList(
        tags$div(class = "panel panel-default",
          tags$div(class = "panel-heading", role = "tab", id = "headingGenomicSummary",
            tags$h4(class = "panel-title",
              tags$a("📋 Genomic Summary Table (click to expand)",
                     "data-toggle" = "collapse", href = "#collapseGenomicSummary", `aria-expanded` = "false", `aria-controls` = "collapseGenomicSummary")
            )
          ),
          tags$div(id = "collapseGenomicSummary", class = "panel-collapse collapse", role = "tabpanel", `aria-labelledby` = "headingGenomicSummary",
            tags$div(class = "panel-body", summary_dt)
          )
        )
      )
    )
  } else {
    cat("## Genomic Summary Table\n\n")
    cat("> Insufficient data to generate genomic summary table.\n\n")
  }
}, error = function(e) {
  cat("## Genomic Summary Table\n\n")
  cat("> An error occurred while generating the genomic summary table:", e$message, "\n\n")
})
```

---

# Isolate Metadata

> This table shows metadata associated with each isolate.

```{r sample_metadata, results='asis', echo=FALSE, message=FALSE, warning=FALSE}
# Using prepare_metadata_for_report() rather than clean_names() again.
df_metadata <- params$metadata %>%
  prepare_metadata_for_report()


sample_dt <- DT::datatable(
  df_metadata,
  options = list(pageLength = 10, lengthMenu = list(c(10, 25, 50, 100, -1), c('10', '25', '50', '100', 'All')), scrollX = TRUE),
  caption = 'Isolate Metadata'
)


htmltools::browsable(
  htmltools::tagList(
    tags$div(class = "panel panel-default",
      tags$div(class = "panel-heading", role = "tab", id = "headingSample",
        tags$h4(class = "panel-title",
          tags$a("📋 Isolate Metadata Table (click to expand)",
                 "data-toggle" = "collapse", href = "#collapseSample", `aria-expanded` = "false", `aria-controls` = "collapseSample")
        )
      ),
      tags$div(id = "collapseSample", class = "panel-collapse collapse", role = "tabpanel", `aria-labelledby` = "headingSample",
        tags$div(class = "panel-body", sample_dt)
      )
    )
  )
)
```

---

# Detailed Results

## Data Quality Summary

```{r assembly-qc-plots, echo=FALSE, message=FALSE, warning=FALSE, results='asis', fig.height=8, fig.width=12}
# 4-panel assembly QC plots w/ outlined thresholds.
tryCatch({
  if (!is.null(params$sample_data$value$df_stats)) {
    cat("> This visualisation shows the distribution of key assembly quality metrics across all *V. cholerae* isolates. Each subplot displays the proportion of genome assemblies within different value ranges, with bars coloured according to inferred quality thresholds.\n\n")
    df_stats <- params$sample_data$value$df_stats
    # clean the column names.
    names(df_stats) <- make.names(names(df_stats), unique = TRUE)
    # Strip % sign from GC content.
    if ("X..GC.CONTENT" %in% names(df_stats)) {
      df_stats[["X..GC.CONTENT"]] <- as.numeric(
        gsub("%", "", df_stats[["X..GC.CONTENT"]], fixed = TRUE)
      )
    }
    # column detection.
    n50_col <- "N50"
    contigs_col <- "NO..CONTIGS"
    length_col <- "GENOME.LENGTH"
    gc_col <- "X..GC.CONTENT"
    # quality categorisation function.
    categorise_quality <- function(value, metric) {
      if (is.na(value)) return("suboptimal")
      switch(metric,
        "n50" = {
          if (value >= 250000) "optimal" 
          else if (value >= 150000) "acceptable" 
          else "suboptimal"
        },
        "contigs" = {
          if (value <= 700) "optimal" 
          else if (value <= 800) "acceptable" 
          else "suboptimal"
        },
        "length" = {
          if (value >= 3300000 && value <= 5300000) "optimal"
          else if ((value >= 3100000 && value < 3300000) || (value > 5300000 && value <= 5500000)) "acceptable"
          else "suboptimal"
        },
        "gc" = {
          if (value >= 41.3 && value <= 48.6) "optimal"
          else if ((value >= 40 && value < 41.3) || (value > 48.6 && value <= 50)) "acceptable"
          else "suboptimal"
        }
      )
    }
    # colour scheme.
    colors <- c("optimal" = "#d4edda", "acceptable" = "#fff3cd", "suboptimal" = "#f8d7da")
    # function to create individual plots.
    create_quality_plot <- function(data_col, metric_name, plot_title, x_label) {
      if (is.null(data_col) || !data_col %in% names(df_stats)) {
        return(NULL)
      }
      # get data.
      values <- df_stats[[data_col]][!is.na(df_stats[[data_col]])]
      if (length(values) == 0) return(NULL)
      # categorise it.
      categories <- sapply(values, function(x) categorise_quality(x, metric_name))
      # special handling for genome length - convert to MB for display.
      if (metric_name == "length") {
        # convert values from base pairs to MBs for plotting.
        display_values <- values / 1e6  # Convert bp to MB.
        # create DF for plotting.
        plot_data <- data.frame(
          value = display_values, 
          category = factor(categories, levels = c("optimal", "acceptable", "suboptimal")),
          stringsAsFactors = FALSE
        )
        # create ggplot w/ MB scale.
        p <- ggplot(plot_data, aes(x = value, fill = category)) +
          geom_histogram(bins = 15, alpha = 0.8, color = "black", size = 0.3) +
          scale_fill_manual(values = colors, name = "Quality") +
          scale_x_continuous(
            name = "Genome Length (MB)",  # updated label to show MB.
            breaks = scales::pretty_breaks(n = 6),  
            labels = function(x) paste0(x, " MB")  # added MB suffix to axis labels.
          ) +
          labs(title = plot_title, y = "Number of Isolates") +
          theme_minimal() +
          theme(
            plot.title = element_text(size = 12, face = "bold"),
            axis.title = element_text(size = 10),
            legend.position = "none"  
          )
      } else {
        # for all other metrics, use standard plotting.
        # create DF for plotting.
        plot_data <- data.frame(
          value = values,
          category = factor(categories, levels = c("optimal", "acceptable", "suboptimal")),
          stringsAsFactors = FALSE
        )
        # create ggplot.
        p <- ggplot(plot_data, aes(x = value, fill = category)) +
          geom_histogram(bins = 15, alpha = 0.8, color = "black", size = 0.3) +
          scale_fill_manual(values = colors, name = "Quality") +
          labs(title = plot_title, x = x_label, y = "Number of Isolates") +
          theme_minimal() +
          theme(
            plot.title = element_text(size = 12, face = "bold"),
            axis.title = element_text(size = 10),
            legend.position = "none"  
          )
      }
      return(p)
    }
    # create all 4 plots:
    plots <- list()
    plots$contigs <- create_quality_plot(contigs_col, "contigs", "Number of Contigs", "Number of Contigs")
    plots$n50 <- create_quality_plot(n50_col, "n50", "N50 Contiguity", "N50 (bp)")
    plots$length <- create_quality_plot(length_col, "length", "Genome Length", "Genome Length (bp)")
    plots$gc <- create_quality_plot(gc_col, "gc", "GC Content", "GC Content (%)")
    # remove NULL plots.
    plots <- plots[!sapply(plots, is.null)]
    if (length(plots) >= 4) {
      # load gridExtra for arranging plots.
      if (!require(gridExtra, quietly = TRUE)) {
        # fallback!
        for (i in seq_along(plots)) {
          print(plots[[i]])
          cat("\n\n")
        }
      } else {
        # create 2x2 grid.
        grid.arrange(
          plots$contigs, plots$n50,
          plots$length, plots$gc,
          ncol = 2, nrow = 2,
          top = paste0("Assembly Quality Control Dashboard (n=", nrow(df_stats), ")")
        )
      }
    } else {
      # show available plots.
      for (i in seq_along(plots)) {
        print(plots[[i]])
        cat("\n\n")
      }
    }
    cat("\n\n")
        # adding legend w/ correct thresholds.
    cat('<div class="quality-legend" style="background-color: #e9ecef; padding: 15px; border-radius: 6px; margin: 20px 0;">')
    cat('<h4 style="margin-top: 0;">Quality Assessment Criteria:</h4>')
    cat('<div style="display: flex; gap: 20px; margin: 10px 0; font-size: 14px;">')
    cat('<div style="display: flex; align-items: center; gap: 8px;">')
    cat('<div style="width: 20px; height: 15px; background-color: #d4edda; border-radius: 3px;"></div>')
    cat('<span><strong>Optimal:</strong> Within optimal range</span>')
    cat('</div>')
    cat('<div style="display: flex; align-items: center; gap: 8px;">')
    cat('<div style="width: 20px; height: 15px; background-color: #fff3cd; border-radius: 3px;"></div>')
    cat('<span><strong>Acceptable:</strong> Within acceptable range</span>')
    cat('</div>')
    cat('<div style="display: flex; align-items: center; gap: 8px;">')
    cat('<div style="width: 20px; height: 15px; background-color: #f8d7da; border-radius: 3px;"></div>')
    cat('<span><strong>Suboptimal:</strong> Outside recommended thresholds</span>')
    cat('</div>')
    cat('</div>')
    cat('<div style="font-size: 12px; color: #6c757d; margin-top: 10px;">')
    cat('<p><strong>N50:</strong> >250kb (optimal), 150-250kb (acceptable), <150kb (suboptimal)</p>')
    cat('<p><strong>Contigs:</strong> ≤700 (optimal), 700-800 (acceptable), >800 (suboptimal)</p>')
    cat('<p><strong>Genome Length:</strong> 3.3-5.3 Mb (optimal), 3.1-3.3 Mb or 5.3-5.5 Mb (acceptable), outside range (suboptimal)</p>')
    cat('<p><strong>GC Content:</strong> 41.3-48.6% (optimal), 40-41.3% or 48.6-50% (acceptable), outside range (suboptimal)</p>')
    cat('</div>')
    cat('</div>')
    cat("\n\n")
    # adding quality summary stats in 2x2 layout.
    cat("### Assembly Quality Summary\n\n")
    # calculate all metrics first.
    total_samples <- nrow(df_stats)
    # N50 metrics.
    n50_values <- df_stats[[n50_col]][!is.na(df_stats[[n50_col]])]
    n50_categories <- sapply(n50_values, function(x) categorise_quality(x, "n50"))
    n50_optimal <- sum(n50_categories == "optimal")
    n50_acceptable <- sum(n50_categories == "acceptable")
    n50_suboptimal <- sum(n50_categories == "suboptimal")
    # contigs metrics.
    contigs_values <- df_stats[[contigs_col]][!is.na(df_stats[[contigs_col]])]
    contigs_categories <- sapply(contigs_values, function(x) categorise_quality(x, "contigs"))
    contigs_optimal <- sum(contigs_categories == "optimal")
    contigs_acceptable <- sum(contigs_categories == "acceptable")
    contigs_suboptimal <- sum(contigs_categories == "suboptimal")
    # length metrics.
    length_values <- df_stats[[length_col]][!is.na(df_stats[[length_col]])]
    length_categories <- sapply(length_values, function(x) categorise_quality(x, "length"))
    length_optimal <- sum(length_categories == "optimal")
    length_acceptable <- sum(length_categories == "acceptable")
    length_suboptimal <- sum(length_categories == "suboptimal")
    # GC metrics.
    gc_values <- df_stats[[gc_col]][!is.na(df_stats[[gc_col]])]
    gc_categories <- sapply(gc_values, function(x) categorise_quality(x, "gc"))
    gc_optimal <- sum(gc_categories == "optimal")
    gc_acceptable <- sum(gc_categories == "acceptable")
    gc_suboptimal <- sum(gc_categories == "suboptimal")
    # create HTML 2x2 layout for quality summary.
    cat('<div style="display: flex; flex-wrap: wrap; gap: 20px; margin-bottom: 20px;">')
    # row 1, Column 1: # of contigs.
    cat('<div style="flex: 1; min-width: 300px;">')
    cat('<h4>Number of Contigs:</h4>')
    cat('<ul>')
    if (contigs_optimal > 0) {
      cat('<li>Optimal: ', contigs_optimal, ' (', format_pct_value(contigs_optimal/total_samples * 100), '%)</li>', sep='')
    }
    if (contigs_acceptable > 0) {
      cat('<li>Acceptable: ', contigs_acceptable, ' (', format_pct_value(contigs_acceptable/total_samples * 100), '%)</li>', sep='')
    }
    if (contigs_suboptimal > 0) {
      cat('<li>Suboptimal: ', contigs_suboptimal, ' (', format_pct_value(contigs_suboptimal/total_samples * 100), '%)</li>', sep='')
    }
    cat('</ul>')
    cat('</div>')
    # row 1, Column 2: N50.
    cat('<div style="flex: 1; min-width: 300px;">')
    cat('<h4>N50:</h4>')
    cat('<ul>')
    if (n50_optimal > 0) {
      cat('<li>Optimal: ', n50_optimal, ' (', format_pct_value(n50_optimal/total_samples * 100), '%)</li>', sep='')
    }
    if (n50_acceptable > 0) {
      cat('<li>Acceptable: ', n50_acceptable, ' (', format_pct_value(n50_acceptable/total_samples * 100), '%)</li>', sep='')
    }
    if (n50_suboptimal > 0) {
      cat('<li>Suboptimal: ', n50_suboptimal, ' (', format_pct_value(n50_suboptimal/total_samples * 100), '%)</li>', sep='')
    }
    cat('</ul>')
    cat('</div>')
    cat('</div>')  # end of first row.
    # second row.
    cat('<div style="display: flex; flex-wrap: wrap; gap: 20px; margin-bottom: 20px;">')
    # row 2, Column 1: genome length.
    cat('<div style="flex: 1; min-width: 300px;">')
    cat('<h4>Genome Length:</h4>')
    cat('<ul>')
    if (length_optimal > 0) {
      cat('<li>Optimal: ', length_optimal, ' (', format_pct_value(length_optimal/total_samples * 100), '%)</li>', sep='')
    }
    if (length_acceptable > 0) {
      cat('<li>Acceptable: ', length_acceptable, ' (', format_pct_value(length_acceptable/total_samples * 100), '%)</li>', sep='')
    }
    if (length_suboptimal > 0) {
      cat('<li>Suboptimal: ', length_suboptimal, ' (', format_pct_value(length_suboptimal/total_samples * 100), '%)</li>', sep='')
    }
    cat('</ul>')
    cat('</div>')
    # row 2, Column 2: GC content.
    cat('<div style="flex: 1; min-width: 300px;">')
    cat('<h4>GC Content:</h4>')
    cat('<ul>')
    if (gc_optimal > 0) {
      cat('<li>Optimal: ', gc_optimal, ' (', format_pct_value(gc_optimal/total_samples * 100), '%)</li>', sep='')
    }
    if (gc_acceptable > 0) {
      cat('<li>Acceptable: ', gc_acceptable, ' (', format_pct_value(gc_acceptable/total_samples * 100), '%)</li>', sep='')
    }
    if (gc_suboptimal > 0) {
      cat('<li>Suboptimal: ', gc_suboptimal, ' (', format_pct_value(gc_suboptimal/total_samples * 100), '%)</li>', sep='')
    }
    cat('</ul>')
    cat('</div>')
    cat('</div>')  # end of second row.
    # samples NOT meeting quality standards:
    cat("### Isolates Not Meeting Quality Standards\n\n")
    # identify sample name column.
    sample_name_col <- NULL
    possible_name_cols <- c("NAME", "name", "Name", "Sample", "sample", "ID", "id", "Genome.Name", "genome_name")
    for (col in possible_name_cols) {
      if (col %in% names(df_stats)) {
        sample_name_col <- col
        break
      }
    }
    # if no name column found, create row numbers instead.
    if (is.null(sample_name_col)) {
      df_stats$Sample_ID <- paste0("Sample_", 1:nrow(df_stats))
      sample_name_col <- "Sample_ID"
    }
    # count suboptimal metrics for each sample.
    failing_samples <- data.frame(
      sample_name = df_stats[[sample_name_col]],
      suboptimal_count = 0,
      failing_metrics = "",
      stringsAsFactors = FALSE
    )
    # check each sample for suboptimal metrics.
    for (i in 1:nrow(df_stats)) {
      suboptimal_metrics <- c()
      # check N50.
      if (!is.na(df_stats[[n50_col]][i])) {
        if (categorise_quality(df_stats[[n50_col]][i], "n50") == "suboptimal") {
          suboptimal_metrics <- c(suboptimal_metrics, "N50")
        }
      }
      # check contigs.
      if (!is.na(df_stats[[contigs_col]][i])) {
        if (categorise_quality(df_stats[[contigs_col]][i], "contigs") == "suboptimal") {
          suboptimal_metrics <- c(suboptimal_metrics, "Contigs")
        }
      }
      # check length.
      if (!is.na(df_stats[[length_col]][i])) {
        if (categorise_quality(df_stats[[length_col]][i], "length") == "suboptimal") {
          suboptimal_metrics <- c(suboptimal_metrics, "Genome Length")
        }
      }
      # check GC content.
      if (!is.na(df_stats[[gc_col]][i])) {
        if (categorise_quality(df_stats[[gc_col]][i], "gc") == "suboptimal") {
          suboptimal_metrics <- c(suboptimal_metrics, "GC Content")
        }
      }
      failing_samples$suboptimal_count[i] <- length(suboptimal_metrics)
      failing_samples$failing_metrics[i] <- paste(suboptimal_metrics, collapse = ", ")
    }
    # identify samples that fail 3 or more metrics (threshold for not meeting quality standards).
    samples_not_meeting_standards <- failing_samples[failing_samples$suboptimal_count >= 3, ]
    cat("> **Quality Standards Threshold:** Isolates are considered as not meeting quality standards if they have suboptimal values for **3 or more** of the 4 key assembly quality metrics (N50, Number of Contigs, Genome Length, GC Content).\n\n")
    if (nrow(samples_not_meeting_standards) > 0) {
      cat(paste0("> **Isolates Not Meeting Quality Standards:** ", nrow(samples_not_meeting_standards), " of ", total_samples, " isolates (", format_pct_value(nrow(samples_not_meeting_standards)/total_samples * 100), "%) do not meet quality standards.\n\n"))
      # create a detailed list of failing samples.
      cat('<div style="background-color: #fff3cd; border: 1px solid #ffeaa7; border-radius: 5px; padding: 15px; margin: 15px 0;">')
      cat('<h4 style="color: #856404; margin-top: 0;">⚠️ Isolates Requiring Quality Review:</h4>')
      cat('<ul style="margin-bottom: 0;">')
      for (i in 1:nrow(samples_not_meeting_standards)) {
        sample_info <- samples_not_meeting_standards[i, ]
        cat('<li><strong>', sample_info$sample_name, '</strong>: ', sample_info$suboptimal_count, ' suboptimal metrics (', sample_info$failing_metrics, ')</li>')
      }
      cat('</ul>')
      cat('<p style="margin-bottom: 0; font-size: 0.9em; color: #856404;"><strong>Recommendation:</strong> These isolates may require technical review, or exclusion from downstream analysis depending on your quality requirements.</p>')
      cat('</div>')
    } else {
      cat("> **All Isolates Meet Quality Standards:** All ", total_samples, " isolates (100%) meet the quality standards threshold.\n\n")
      
      cat('<div style="background-color: #d4edda; border: 1px solid #c3e6cb; border-radius: 5px; padding: 15px; margin: 15px 0;">')
      cat('<h4 style="color: #155724; margin-top: 0;">Acceptable Data Quality</h4>')
      cat('<p style="margin-bottom: 0;">All isolates in this dataset meet the acceptable quality standards.</p>')
      cat('</div>')
    }
  } else {
    cat("## Assembly Statistics Quality Control\n\n")
    cat("> Assembly statistics data not available for quality control visualisation.\n\n")
  }
}, error = function(e) {
  cat("## Assembly Statistics Quality Control\n\n")
  cat("> **ERROR:** ", e$message, "\n\n")
})


# adding warning here about SNP accuracy vs assembly metrics.
cat("\n\n")
cat('<div class="alert alert-warning" role="alert">')
cat('<h4 class="alert-heading">⚠️ Important Note on Assembly Quality Metrics and SNP Accuracy</h4>')
cat('<p>Traditional assembly metrics (N50, contig count, genome length, GC content) assess the structural quality of genome assemblies but <strong>do not detect systematic sequencing errors</strong> that can introduce spurious single nucleotide polymorphisms (SNPs). Older chemistries pertaining to some long-read sequencing technologies (e.g., Oxford Nanopore) may produce assemblies with excellent traditional metrics while potentially harbouring high error rates that generate false SNPs.</p>')
cat('<p>This is particularly problematic for phylogenetic analysis and outbreak investigation in highly clonal lineages such as <em>V. cholerae</em> 7PET, where true isolates typically differ by only 0-20 SNPs. <strong>If your assemblies show good traditional metrics but the phylogenetic tree displays unusually long branch lengths or high SNP distances between epidemiologically linked isolates, this may indicate sequencing errors rather than true genetic variation.</strong></p>')
cat('<p class="mb-0">Always critically evaluate the phylogenetic tree and 7PET SNP distance analysis (see below) in conjunction with assembly statistics when interpreting genomic relationships.</p>')
cat('</div>')
cat("\n\n")
```

---------------------------

## Isolate Characterisation


```{r ST-summary, results='asis', echo=FALSE, message=FALSE, warning=FALSE}
# ST summary:
st_col <- if ("mlst_st_o1_o139_pub_mlst" %in% names(df_typing)) {
  "mlst_st_o1_o139_pub_mlst"
} else if ("mlst_st_non_o1_o139_pub_mlst" %in% names(df_typing)) {
  "mlst_st_non_o1_o139_pub_mlst"  # fall back
} else {
  st_candidates <- names(df_typing)[grepl("mlst_st|^st$", names(df_typing), ignore.case = TRUE)]
  if (length(st_candidates) > 0) st_candidates[1] else NULL
}

if (is.null(st_col) || !st_col %in% names(df_typing)) {
  cat("> **Sequence Type (ST):** ST column not found in typing data.\n")
} else {
  st_counts <- df_typing %>%
    count(.data[[st_col]]) %>%
    arrange(desc(n))
  total <- sum(st_counts$n)
  # Separate normal STs (≤5 chars e.g. ST69, ST515) from anomalous long ones.
  normal_sts    <- st_counts %>% filter(nchar(as.character(.data[[st_col]])) <= 5)
  anomalous_sts <- st_counts %>% filter(nchar(as.character(.data[[st_col]])) > 5)
  total_anomalous <- sum(anomalous_sts$n)
  # Create sentences for normal STs.
  st_sentences <- sapply(1:nrow(normal_sts), function(i) {
    count    <- normal_sts$n[i]
    st_value <- normal_sts[[st_col]][i]
    if (count == 1) {
      glue::glue("{count} isolate is ST{st_value}")
    } else {
      glue::glue("{count} isolates are ST{st_value}")
    }
  })
  # Group anomalous STs into a single entry if they exist.
  if (total_anomalous > 0) {
    anomalous_sentence <- if (total_anomalous == 1) {
      glue::glue("{total_anomalous} isolate is an anomalous ST")
    } else {
      glue::glue("{total_anomalous} isolates are anomalous STs")
    }
    st_sentences <- c(st_sentences, anomalous_sentence)
  }
  # Combine into a single readable sentence.
  if (length(st_sentences) == 0) {
    final_sentence <- "no valid ST assignments"
  } else if (length(st_sentences) == 1) {
    final_sentence <- st_sentences[1]
  } else if (length(st_sentences) == 2) {
    final_sentence <- paste(st_sentences, collapse = " and ")
  } else {
    final_sentence <- paste0(
      paste(head(st_sentences, -1), collapse = ", "),
      ", and ",
      tail(st_sentences, 1)
    )
  }
  cat(glue("> **Sequence Type (ST):** In the Typing table, the ST of {total} isolates were identified: {final_sentence}. **ST69** is one of the STs often seen for the 7PET lineage of *V. cholerae*. Another sequence type that is sometimes seen for pandemic lineage *V. cholerae* is **ST515**. If an isolate is ST69 or ST515, it likely belongs to the pandemic lineage. Also, note that if an isolate is not ST69 or ST515, it is still possible that the isolate belongs to the pandemic lineage but may have a rare sequence type. If your isolate has sequence type ST69 or ST515 in the Octavia *et al.*, (2013) MLST scheme, and/or belongs to the VC1 PopPUNK cluster, then it likely belongs to the current pandemic lineage (7PET lineage) [3]. On the other hand, if your isolate is not ST69 or ST515 in the Octavia *et al.*, (2013) MLST scheme, and it does not belong to the VC1 PopPUNK cluster, it likely belongs to some other *V. cholerae* lineage. However, this information from MLST is just based on seven housekeeping genes, so to be more confident of these inferences, please analyse carefully the phylogenetic tree containing the study isolates below, as well as the contextual isolates from known *V. cholerae* lineages."), "\n")
}
```


```{r typing-summary, results='asis', echo=FALSE, message=FALSE, warning=FALSE}
# load in & clean names of data.
df_typing <- params$sample_data$value$typing %>%
  clean_names()


# serogroup summary.
serogroup_counts <- df_typing %>%
  count(v_cholerae_serogroup) %>%
  arrange(desc(n))
total <- sum(serogroup_counts$n)
serogroup_sentences <- glue::glue("{serogroup_counts$n} isolates are predicted to be serogroup {serogroup_counts$v_cholerae_serogroup}")


if (nrow(serogroup_counts) == 1) {
  final_sentence <- serogroup_sentences
} else if (nrow(serogroup_counts) == 2) {
  final_sentence <- paste(serogroup_sentences, collapse = " and ")
} else {
  final_sentence <- paste0(
    paste(head(serogroup_sentences, -1), collapse = ", "),
    ", and ",
    tail(serogroup_sentences, 1)
  )
}


cat(glue("> **Serogroup:** In the Typing table, the serogroups of {total} isolates were predicted from the genotypic data: {final_sentence}. *V. cholerae* is classified into over 200 serogroups based on variations in their O antigens. While many serogroups exist, only two, **O1** and **O139**, are known to cause cholera epidemics and are characterised by producing cholera toxin. Serogroups other than O1 and O139 are generally designated as non-O1, non-O139, or nonagglutinating vibrios (NAGs) and may cause mild diarrhoeal illness but are not associated with cholera epidemics."), "\n")
```

```{r inctyper-summary, results='asis', echo=FALSE, message=FALSE, warning=FALSE}
# inc types summary.
inc_counts <- df_typing %>%
  count(inc_types) %>%
  arrange(desc(n))
total <- sum(inc_counts$n)
inc_sentences <- glue::glue("{inc_counts$n} isolates have ***{inc_counts$inc_types}*** plasmid sequences")


if (nrow(inc_counts) == 1) {
  final_sentence <- inc_sentences
} else if (nrow(inc_counts) == 2) {
  final_sentence <- paste(inc_sentences, collapse = " and ")
} else {
  final_sentence <- paste0(
    paste(head(inc_sentences, -1), collapse = ", "),
    ", and ",
    tail(inc_sentences, 1)
  )
}


cat(glue("> **PlasmidFinder (Plasmid):** Pathogenwatch utilises the PlasmidFinder tool to identify plasmid sequences in *V. cholerae* genomes. In the Typing table, a total of {total} isolates were analysed for plasmid sequences: {final_sentence}."), "\n")
```

```{r lineage-summary, results='asis', echo=FALSE, message=FALSE, warning=FALSE}
# load data.
if (!exists("df_typing") || is.null(df_typing)) {
  df_typing <- params$sample_data$value$typing
  if (!is.null(df_typing)) {
    df_typing <- df_typing %>% clean_names()
  }
}


if (!exists("vir") || is.null(vir)) {
  vir <- params$sample_data$value$vir
}


# LINEAGE ASSESSMENT:
# run enhanced analysis on all samples first - because this is for the lineage summary display.
tryCatch({
  enhanced_results <- enhanced_gtfcc_lineage_assessment(df_typing, vir)
  # generate main lineage summary.
  lineage_summary <- enhanced_results$summary
  cat(lineage_summary, "\n\n")
  # adding detailed breakdown if theres some quality concerns.
  if (length(enhanced_results$quality_concerns) > 0) {
    tryCatch({
      # generate structured warning section.
      quality_report <- generate_quality_concerns_report(enhanced_results$quality_concerns)
      cat(quality_report, "\n\n")
      # if error:
    }, error = function(e) {
      # fallback quality concerns display.
      cat('> **Quality Concerns Detected:** ', length(enhanced_results$quality_concerns), ' isolates have merged PopPUNK clusters that may indicate quality issues.\n\n')
    })
    # interpretive guidance here:
    cat('> **Understanding Uncertain PopPUNK Lineage Assignments:**\n')
    cat('> \n')
    cat('> When PopPUNK cannot clearly assign an isolate to a single reference cluster, it may produce **merged clusters** (e.g., "1_923" or "1_823_923_1496_1499") or **novel cluster** assignments (e.g., cluster 1870). These uncertain assignments require careful interpretation as they may still represent 7PET pandemic lineage despite their clustering.\n')
    cat('> \n')
    cat('> **Types of Uncertain Assignments:**\n')
    cat('> \n')
    cat('> • **Merged Clusters**: Multiple cluster numbers separated by underscores indicate the algorithm detected genomic sequences matching several reference clusters simultaneously\n')
    cat('> \n')
    cat('> • **Novel Clusters**: High-numbered clusters (≥ 1870) may represent lineages not present in the current PopPUNK reference database\n')
    cat('> \n\n')
    cat('> **Evidence-Based Classification System:**\n')
    cat('> \n')
    cat('> To determine the likelihood of 7PET lineage despite uncertain clustering, we evaluate three key supporting markers:\n')
    cat('> \n')
    cat('> 1. **Complete toxigenic profile** (*ctxA* + *ctxB* cholera toxin genes present)\n')
    cat('> \n')
    cat('> 2. **Pandemic sequence types** (ST69 or ST515 assignment)\n')
    cat('> \n')
    cat('> 3. **Epidemic serogroups** (O1 or O139 prediction)\n')
    cat('> \n\n')
  }
  # creating a FILTERED version of enhanced_results for GTFCC assessment: the lineage summary above shows ALL samples, but the GTFCC assessment in the implications section must only use samples meeting quality thresholds - prepare filtered data for GTFCC assessment.
  if (exists("samples_passing_quality") && length(samples_passing_quality) > 0 && 
      exists("n_failing_samples") && n_failing_samples > 0) {
    # filter typing data to samples meeting quality thresholds.
    typing_filtered <- df_typing
    vir_filtered <- vir
    typing_name_col <- NULL
    possible_names <- c("name", "NAME", "Name", "genome_name", "Genome.Name", "Genome Name", "sample", "Sample", "id", "ID")
    for (col in possible_names) {
      if (!is.null(df_typing) && col %in% names(df_typing)) {
        typing_name_col <- col
        break
      }
    }
    if (!is.null(typing_name_col) && !is.null(df_typing)) {
      typing_filtered <- df_typing %>% 
        filter(.data[[typing_name_col]] %in% samples_passing_quality)
    }
    # also need to filter virulence data.
    if (!is.null(vir)) {
      vir_name_col <- NULL
      for (col in possible_names) {
        if (col %in% names(vir)) {
          vir_name_col <- col
          break
        }
      }
      if (!is.null(vir_name_col)) {
        vir_filtered <- vir %>% 
          filter(.data[[vir_name_col]] %in% samples_passing_quality)
      }
    }
    # now need to re-run enhanced analysis on filtered data for GTFCC assessment - this creates a new enhanced_results that only contains samples meeting quality thresholds.
    enhanced_results_gtfcc <- enhanced_gtfcc_lineage_assessment(typing_filtered, vir_filtered)
  }
  # if error:
}, error = function(e) {
  # fallback to basic lineage summary in case of error.
  cat("> **Enhanced analysis failed, using standard summary.**\n\n")
  if (!is.null(df_typing)) {
    # find VC column.
    vc_col_name <- NULL
    possible_vc_names <- c("vc", "VC", "Vc", "vC")
    for (col_name in possible_vc_names) {
      if (col_name %in% names(df_typing)) {
        vc_col_name <- col_name
        break
      }
    }
    if (!is.null(vc_col_name)) {
      lineage_counts <- df_typing %>%
        count(.data[[vc_col_name]]) %>%
        arrange(desc(n))
      total <- sum(lineage_counts$n)
      lineage_sentences <- glue::glue("{lineage_counts$n} are **PopPUNK cluster {lineage_counts[[vc_col_name]]}**")
      if (nrow(lineage_counts) == 1) {
        final_sentence <- lineage_sentences
      } else if (nrow(lineage_counts) == 2) {
        final_sentence <- paste(lineage_sentences, collapse = " and ")
      } else {
        final_sentence <- paste0(
          paste(head(lineage_sentences, -1), collapse = ", "),
          ", and ",
          tail(lineage_sentences, 1)
        )
      }
      cat(glue("> **Lineage Summary:** In the Typing table here, {total} isolates were typed: {final_sentence}."), "\n\n")
    }
  }
})
```

<br>

```{r poppunk-reference-table, results='asis', echo=FALSE, message=FALSE, warning=FALSE}
# PopPUNK Lineage Reference Table, generated from POPPUNK_LINEAGE_REFERENCE function in utils.R so it always matches the annotation that poppunk_lineage_label() puts in the tree tooltips and map popups.
poppunk_ref <- POPPUNK_LINEAGE_REFERENCE
names(poppunk_ref) <- c("PopPUNK cluster(s)", "Described lineage")
cat("<details>\n\n")
cat("<summary><strong>📘 PopPUNK Lineage Reference Table</strong> (click to expand)</summary>\n\n")
cat("<br>\n\n")
cat(knitr::kable(poppunk_ref, format = "markdown", align = c("l", "l"), row.names = FALSE), sep = "\n")
cat("\n\n<br>\n\n")
cat("</details>\n\n")
```

<br>

```{r sublineage-summary, results='asis', echo=FALSE, message=FALSE, warning=FALSE}
# SUBLINEAGE ANALYSIS (Geno7PET) - the counterpart to the Lineage Analysis above....
if (!is.null(df_typing) && !is.null(find_geno7pet_sublineage_column(df_typing))) {
  sublineage_results <- summarise_geno7pet_sublineages(df_typing)
  intro <- paste0(
    "> **Sublineage Analysis:** Since the 1960s, the 7PET pandemic lineage has split into many sublineages ",
    "(e.g. AFR10, AFR15, BD-2). Geno7PET is an *in silico* genotyping method for assigning 7PET genomes to ",
    "those sublineages, based on signature SNPs (single nucleotide polymorphisms) for each sublineage. Each genome ",
    "is assigned a hierarchical, dot-delimited Geno7PET class corresponding to a named 7PET sublineage - for ",
    "example, sublineage AFR10 is Geno7PET class 3.1.4. The Geno7PET Sublineage Reference Table below gives this ",
    "correspondence for every class the method can return; further details of the method itself are available at ",
    "<a href=\"https://github.com/avrilcoghlan/geno7PET\" target=\"_blank\">geno7PET</a>. ",
    "Because a sublineage of 7PET only means anything for a genome that is itself 7PET, Pathogenwatch reports the ",
    "Geno7PET class only for isolates assigned to PopPUNK cluster VC1. Isolates in a non-VC1 cluster are ",
    "therefore reported here as **Not 7PET**, and isolates whose PopPUNK assignment is uncertain, or for which Geno7PET simply cannot determine the sublineage, are reported as 'unclassifiable' rather than Not 7PET."
  )
  if (sublineage_results$n_assigned > 0) {
    findings <- paste0(
      " **Summary:** Of the ", sublineage_results$n_total, " isolates typed, ",
      geno7pet_sublineage_list_text(sublineage_results$counts), "."
    )
    if (sublineage_results$n_unclassifiable > 0) {
      findings <- paste0(
        findings, " Geno7PET could not assign a sublineage to ", sublineage_results$n_unclassifiable,
        if (sublineage_results$n_unclassifiable == 1) " VC1 isolate, which is" else " VC1 isolates, which are",
        " reported as unclassifiable."
      )
    }
    if (sublineage_results$n_undetermined > 0) {
      findings <- paste0(
        findings, " ", sublineage_results$n_undetermined,
        if (sublineage_results$n_undetermined == 1) " isolate with an uncertain PopPUNK cluster assignment is"
        else " isolates with an uncertain PopPUNK cluster assignment are",
        " also reported as unclassifiable."
      )
    }
    if (sublineage_results$n_not_7pet > 0) {
      findings <- paste0(
        findings,
        if (sublineage_results$n_not_7pet == 1) {
          " A further isolate is not 7PET, and so has no 7PET sublineage."
        } else {
          paste0(" A further ", sublineage_results$n_not_7pet,
                 " isolates are not 7PET, and so have no 7PET sublineage.")
        }
      )
    }
  } else if (sublineage_results$n_unclassifiable > 0) {
    # VC1 isolates are present & Geno7PET ran, but couldnt place any of them in a sublineage.
    findings <- paste0(
      " **Summary:** Geno7PET could not assign a sublineage to ", sublineage_results$n_unclassifiable,
      " of the ", sublineage_results$n_vc1,
      if (sublineage_results$n_vc1 == 1) " isolate" else " isolates",
      " assigned to PopPUNK cluster VC1 (7PET) in this dataset, so ",
      if (sublineage_results$n_unclassifiable == 1) "it is" else "these are",
      " reported as unclassifiable."
    )
  } else if (sublineage_results$n_vc1 > 0) {
    # VC1 isolates are present but none carry a class - the column is in the upload but empty for them. Report the result as missing from the data rather than as an absence of VC1 isolates.
    findings <- paste0(
      " **Summary:** The uploaded typing table contains no Geno7PET result for the ",
      sublineage_results$n_vc1,
      if (sublineage_results$n_vc1 == 1) " isolate" else " isolates",
      " assigned to PopPUNK cluster VC1 (7PET) in this dataset, so no sublineages could be reported."
    )
  } else if (sublineage_results$n_undetermined > 0) {
    findings <- paste0(
      " **Summary:** No isolates in this dataset were assigned to PopPUNK cluster VC1 (7PET), so no Geno7PET ",
      "sublineages were determined. ", sublineage_results$n_undetermined,
      if (sublineage_results$n_undetermined == 1) " isolate has" else " isolates have",
      " an uncertain PopPUNK cluster assignment and may still be 7PET - see the lineage assessment above."
    )
  } else {
    findings <- paste0(
      " **Summary:** No isolates in this dataset were assigned to PopPUNK cluster VC1 (7PET), so no Geno7PET ",
      "sublineages were determined."
    )
  }
  cat(intro, findings, "\n\n", sep = "")
}
```

```{r geno7pet-reference-table, results='asis', echo=FALSE, message=FALSE, warning=FALSE}
# Geno7PET Sublineage Reference Table, like as is in in the Level 1 report - generated from GENO7PET_SUBLINEAGE_REFERENCE function in utils.R so the class
# list, genome counts and literature correspondences match the annotations used elsewhere. Shown only when the upload HAS the column.
if (!is.null(df_typing) && !is.null(find_geno7pet_sublineage_column(df_typing))) {
  geno7pet_ref <- GENO7PET_SUBLINEAGE_REFERENCE
  geno7pet_ref$n_genomes <- format(geno7pet_ref$n_genomes, big.mark = ",", trim = TRUE)
  names(geno7pet_ref) <- c("Geno7PET class",
                           "Genomes in Vibriowatch reference set (n = 6,014)",
                           "Correspondence to previously named 7PET sublineage(s) or clade(s)")
  cat("<br>\n\n")
  cat("<details>\n\n")
  cat("<summary><strong>🧬 Geno7PET Sublineage Reference Table</strong> (click to expand)</summary>\n\n")
  cat("<br>\n\n")
  cat(knitr::kable(geno7pet_ref, format = "markdown", align = c("l", "r", "l"), row.names = FALSE), sep = "\n")
  cat("\n\n<br>\n\n")
  cat("</details>\n\n")
}
```

<br>


```{r typing, results='asis', echo=FALSE, message=FALSE, warning=FALSE}
# remove REFERENCE column.
df_typing_display <- df_typing
if ("reference" %in% names(df_typing_display)) {
  df_typing_display <- df_typing_display %>% select(-reference)
}


# typing datatable:
typing_dt <- DT::datatable(
  df_typing_display,
  options = list(pageLength = 10, lengthMenu = list(c(10, 25, 50, 100, -1), c('10', '25', '50', '100', 'All')), scrollX = TRUE),
  caption = 'Typing Results'
)


htmltools::browsable(
  htmltools::tagList(
    tags$div(class = "panel panel-default",
      tags$div(class = "panel-heading", role = "tab", id = "headingTyping",
        tags$h4(class = "panel-title",
          tags$a("📋 Typing Table (click to expand)",
                 "data-toggle" = "collapse", href = "#collapseTyping", `aria-expanded` = "false", `aria-controls` = "collapseTyping")
        )
      ),
      tags$div(id = "collapseTyping", class = "panel-collapse collapse", role = "tabpanel", `aria-labelledby` = "headingTyping",
        tags$div(class = "panel-body", typing_dt)
      )
    )
  )
)
```

---

## Virulence & Antimicrobial Resistance (AMR) Overview

### Virulence Profile

> Vista is a virulence and genotype annotation tool for *V. cholerae*. The Vista tool provides biotype, and serogroup assignments, along with identification of virulence markers and functionally associated clusters of virulence genes.
>
> **How it works:** Submitted genomes are searched against a library of representative genes using blastn along with curated E-value and percent identity thresholds. These matches are then used to infer the genotypes and presence of known virulence factors in *V. cholerae*. For more information about how Pathogenwatch calculates virulence, please see here - <a href="https://cgps.gitbook.io/pathogenwatch/technical-descriptions-of-analysis-tools/lineage-and-genotyping/vista" target="_blank">Pathogenwatch/Vista</a>. 
>
> The below heatmap and table represent virulence genes/clusters that are either present, incomplete, or not found in the isolates. Present indicates that the virulence gene or gene cluster is present in its entirety. Incomplete indicates that the virulence gene in question may be truncated or interrupted and thus only partly present, or in the case of a virulence gene cluster it may be missing some key genes within that cluster. Not found indicates that the virulence gene or the entirity of the virulence gene cluster has not been found in the isolate.
Important *V. cholerae* virulence genes/clusters are listed first: **ctxA** and **ctxB**, followed by the **VPI-1 genomic island** (shown as the **TCP cluster** in older Pathogenwatch outputs). *ctxA* and *ctxB* each encode the subunits required to produce the cholera toxin. The toxin-coregulated pilus (TCP) gene cluster is carried on the *Vibrio* pathogenicity island VPI-1, so the presence or absence of VPI-1 is an important indicator of virulence potential. TCP is a type IV pilus that allows the bacteria to colonise the intestine, and it is also the receptor for CTXΦ, the bacteriophage that carries the cholera toxin genes. The information presented in the heatmap derives from the table given below (click to expand).

```{r virulence-heatmap, echo=FALSE, message=FALSE, warning=FALSE, fig.width=9, fig.height=8}
# virulence heatmap.
if (!is.null(params$sample_data$value$vir)) {
  tryCatch({
    vir <- params$sample_data$value$vir
    exclude_cols <- c()
    meta_patterns <- c("genome.*name", "genome.*id", "library.*version", "version", "name", "id", "Genome Name", "Genome ID", "Library Version", "Version", "genome.name", "genome.id", "library.version", "Genome.Name", "Genome.Id", "Library.Version")
    for (col in names(vir)) {
      if (any(sapply(meta_patterns, function(pattern) grepl(pattern, col, ignore.case = TRUE)))) {
        exclude_cols <- c(exclude_cols, col)
      }
    }
    # find the isolate-name column:
    name_col <- NULL
    for (pattern in c("Genome Name", "Genome.Name", "genome.name", "name", "NAME")) {
      matches <- grep(pattern, names(vir), ignore.case = TRUE)
      if (length(matches) > 0) {
        name_col <- names(vir)[matches[1]]
        break
      }
    }
    if (is.null(name_col)) {
      name_col <- names(vir)[1]
      message("No name column identified, using first column: ", name_col)
    } else {
      message("Using name column: ", name_col)
    }
    # make sure the name column itself isnt on the exclude list.
    exclude_cols <- setdiff(exclude_cols, name_col)
    message("Columns to exclude from virulence heatmap: ", paste(exclude_cols, collapse = ", "))
    # reduce to just the virulence-gene columns and set row names from the isolate name column.
    virulence_clean <- vir %>%
      select(all_of(name_col), everything()) %>%
      select(-any_of(exclude_cols)) %>%
      column_to_rownames(var = name_col)
    if (ncol(virulence_clean) == 0) {
      stop("No virulence-gene columns found after excluding metadata columns")
    }
    message("Virulence columns retained: ", paste(names(virulence_clean), collapse = ", "))
    # reorder so the key virulence factors come first.
    priority_columns <- c("ctxA", "ctxB", "VPI-1 genomic island", "TCP cluster")
    all_columns <- colnames(virulence_clean)
    remaining_columns <- setdiff(all_columns, priority_columns)
    new_column_order <- intersect(c(priority_columns, remaining_columns), all_columns)
    virulence_clean <- virulence_clean[, new_column_order]
    # recode the categorical values to numeric for the heatmap. 
    virulence_numeric <- virulence_clean
    for (col in names(virulence_numeric)) {
      virulence_numeric[[col]] <- case_when(
        toupper(as.character(virulence_numeric[[col]])) == "PRESENT"    ~ 2,
        toupper(as.character(virulence_numeric[[col]])) == "INCOMPLETE" ~ 1,
        toupper(as.character(virulence_numeric[[col]])) == "NOT FOUND"  ~ 0,
        TRUE ~ NA_real_
      )
    }
    virulence_numeric <- as.matrix(virulence_numeric)
    # colour scheme 
    present_vals   <- sort(unique(as.vector(virulence_numeric[!is.na(virulence_numeric)])))
    has_present    <- 2 %in% present_vals
    has_incomplete <- 1 %in% present_vals
    has_not_found  <- 0 %in% present_vals
    if (has_present && has_incomplete && has_not_found) {
      hm_colours <- c("#e0e0e0", "#ffd700", "#d32f2f"); hm_limits <- c(0, 2); override_colour <- NULL
    } else if (has_present && has_incomplete) {
      hm_colours <- c("#ffd700", "#d32f2f"); hm_limits <- c(1, 2); override_colour <- NULL
    } else if (has_present && has_not_found) {
      hm_colours <- c("#e0e0e0", "#d32f2f"); hm_limits <- c(0, 2); override_colour <- NULL
    } else if (has_incomplete && has_not_found) {
      hm_colours <- c("#e0e0e0", "#ffd700"); hm_limits <- c(0, 1); override_colour <- NULL
    } else if (has_present) {
      hm_colours <- c("#e0e0e0", "#ffd700", "#d32f2f"); hm_limits <- c(0, 2); override_colour <- "#d32f2f"
    } else if (has_incomplete) {
      hm_colours <- c("#e0e0e0", "#ffd700", "#d32f2f"); hm_limits <- c(0, 2); override_colour <- "#ffd700"
    } else {
      hm_colours <- c("#e0e0e0", "#ffd700", "#d32f2f"); hm_limits <- c(0, 2); override_colour <- "#e0e0e0"
    }
    p <- heatmaply(
      virulence_numeric,
      xlab = "Virulence Factors",
      ylab = "Genomes",
      main = "Virulence Profile",
      colors = hm_colours,
      limits = hm_limits,
      row_dend_left = FALSE,
      dendrogram = "none",
      showticklabels = c(TRUE, TRUE),
      grid_color = "white",
      hide_colorbar = TRUE,
      plot_width = NULL,
      plot_height = NULL,
      custom_hovertext = NULL,
      margins = c(60, 100, 40, 120)
    )
    if (!is.null(override_colour)) {
      p$x$data[[1]]$colorscale <- list(c(0, override_colour), c(1, override_colour))
    }
    # legend annotations.
    p$x$layout$annotations <- c(
      p$x$layout$annotations,
      list(
        list(x = 1.02, y = 1.05, xref = "paper", yref = "paper",
             text = "<b>Legend</b>", showarrow = FALSE,
             xanchor = "left", font = list(size = 12)),
        list(x = 1.02, y = 0.95, xref = "paper", yref = "paper",
             text = "■", showarrow = FALSE, xanchor = "left",
             font = list(size = 20, color = "#d32f2f")),
        list(x = 1.05, y = 0.95, xref = "paper", yref = "paper",
             text = "Present", showarrow = FALSE, xanchor = "left",
             font = list(size = 11)),
        list(x = 1.02, y = 0.88, xref = "paper", yref = "paper",
             text = "■", showarrow = FALSE, xanchor = "left",
             font = list(size = 20, color = "#ffd700")),
        list(x = 1.05, y = 0.88, xref = "paper", yref = "paper",
             text = "Incomplete", showarrow = FALSE, xanchor = "left",
             font = list(size = 11)),
        list(x = 1.02, y = 0.81, xref = "paper", yref = "paper",
             text = "■", showarrow = FALSE, xanchor = "left",
             font = list(size = 20, color = "#e0e0e0")),
        list(x = 1.05, y = 0.81, xref = "paper", yref = "paper",
             text = "Not found", showarrow = FALSE, xanchor = "left",
             font = list(size = 11))
      )
    )
    p
  }, error = function(e) {
    message("Error in virulence heatmap creation: ", e$message)
    cat("Unable to create virulence heatmap due to an error: ", e$message,
        ". Please check the format of your virulence data.")
  })
} else {
  cat("No virulence data available.")
}


if (!is.null(vir)) {
  vir_dt <- DT::datatable(
    vir,
    options = list(pageLength = 10, lengthMenu = list(c(10, 25, 50, 100, -1), c('10', '25', '50', '100', 'All')), scrollX = TRUE),
    caption = 'Virulence Profile Table'
  )
  htmltools::browsable(
    htmltools::tagList(
      tags$div(class = "panel panel-default",
        tags$div(class = "panel-heading", role = "tab", id = "headingVIR",
          tags$h4(class = "panel-title",
            tags$a("📋 Virulence Profile Table (click to expand)",
                   "data-toggle" = "collapse", href = "#collapseVIR", `aria-expanded` = "false", `aria-controls` = "collapseVIR")
          )
        ),
        tags$div(id = "collapseVIR", class = "panel-collapse collapse", role = "tabpanel", `aria-labelledby` = "headingVIR",
          tags$div(class = "panel-body", vir_dt)
        )
      )
    )
  )
} else {
  cat("No virulence data available to display in table format.")
}
```


### Predicted Antimicrobial Resistance Profile

> The predicted antimicrobial resistance (AMR) profile - i.e. the antibiotics for which potential resistance phenotypes inferred from the genotypic information have been identified for each assembly - is shown in this interactive heatmap and table.
>
> The heatmap is showing predicted AMR profiles for *V. cholerae* analysis isolates across various antibiotics. Resistance levels are color-coded as seen in the legend, with genomes on the y-axis and antibiotics on the x-axis. Resistant indicates that all components for a particular AMR mechanism known to confer resistance to a known antibiotic are present in the isolate. Intermediate (partial resistance) indicates that some, but not all, components for a particular AMR mechanism known to confer resistance to a known antibiotic are present in the isolate. Not found indicates that no components for a particular AMR mechanism known to confer resistance to a known antibiotic are present in the isolate. Note that both resistant and intermediate values contribute to the Frontline AMR Scores displayed on the map. Please find the Frontline AMR Score criteria below. The first 3 antibiotics listed are frontline antibiotics for the treatment of cholera (according to the GTFCC) - **Doxycycline**, **Azithromycin**, and **Ciprofloxacin** [4]. Other antibiotics commonly used to treat cholera include **Tetracycline**. Particular attention should be placed on predicted resistance to these antibiotics specifically. The information shown in the heatmap derives from the table given below (click to expand).
>
> It is important to highlight that these are predictions based on the genomic data available, and should be confirmed by antimicrobial susceptibility testing protocols in the laboratory. As a genomic report card, VibReport's AMR displays always reflect Pathogenwatch's genomic predictions - if you have already determined the AMR phenotypes for each isolate based on laboratory testing protocols and included them in the private metadata uploaded, this observed data does not replace or override the predicted AMR profile shown here. Instead, it is compared against these genotypic-based predictions in the phenotype-genotype concordance section, so you can see whether your laboratory-observed results agree with Pathogenwatch's genomic predictions. Consolidation between laboratory-proven AMR phenotypes and predicted AMR profiles from genotypic data is highly recommended, if both data are readily available. For more information on the Pathogenwatch AMR prediction mechanism, please see here - <a href="https://cgps.gitbook.io/pathogenwatch/technical-descriptions-of-analysis-tools/antimicrobial-resistance-prediction/pw-amr" target="_blank">Pathogenwatch/AMR-prediction</a>. In addition to this, the code built into the Pathogenwatch AMR library which determines the predicted AMR profiles of *V. cholerae* isolates based on specific gene or SNP presence/absence can be found here - <a href="https://github.com/pathogenwatch/amr-libraries/blob/main/666.toml" target="_blank">github.com/pathogenwatch/amr-libraries/blob/main/666.toml</a>.

```{r amr-summary, results='asis', echo=FALSE, message=FALSE, warning=FALSE}
# AMR summary:
amr <- params$sample_data$value$amr


# trying to use utility function if theyre avail again.
if (exists("generate_amr_summary") && !is.null(amr)) {
  amr_summary <- generate_amr_summary(amr)
  cat(paste0("> ", amr_summary), "\n")
} else if (!is.null(amr)) {
  # firstly, we gotta determine the column structure of amr data for genome names.
  genome_col <- NULL
  if ("Genome.Name" %in% names(amr)) {
    genome_col <- "Genome.Name"
  } else if ("Genome Name" %in% names(amr)) {
    genome_col <- "Genome Name"
  } else if (any(grepl("genome.*name", tolower(names(amr)), ignore.case = TRUE))) {
    # find the first column that matches "genome name" pattern.
    genome_col <- names(amr)[grep("genome.*name", tolower(names(amr)), ignore.case = TRUE)][1]
  }
  # now handle the AMR data based on the structure.
  if (!is.null(genome_col)) {
    # find columns that are likely antibiotics (skip ID / metadata columns).
    skip_cols <- c("Genome.ID", "Genome ID", "ID", "Version", "Library.Version", "Library Version")
    skip_cols <- c(skip_cols, genome_col)
    amr_data <- amr[, !(names(amr) %in% skip_cols)]
    # create summary table.
    amr_summary <- sapply(amr_data, function(x) {
      tbl <- table(factor(x, levels = c("RESISTANT", "INTERMEDIATE", "NOT_FOUND")))
      if (length(tbl) == 0) return(c(RESISTANT = 0, INTERMEDIATE = 0, NOT_FOUND = 0))
      return(tbl)
    })
    amr_summary_df <- as.data.frame(t(amr_summary))
    amr_summary_df$antibiotic <- rownames(amr_summary_df)
    rownames(amr_summary_df) <- NULL
    # frontline antibiotics.
    first_line <- c("Doxycycline", "Azithromycin", "Ciprofloxacin")
    # function to highlight frontline drugs.
    highlight_abx <- function(names) {
      ifelse(names %in% first_line,
             glue("**{names}** *(frontline antibiotic)*"),
             names)
    }
    # build resistant sentence fragments.
    resist_rows <- amr_summary_df %>% filter(RESISTANT > 0)
    resist_text <- if (nrow(resist_rows) > 0) {
      resist_rows$antibiotic_fmt <- highlight_abx(resist_rows$antibiotic)
      resist_rows$isolate_word <- ifelse(resist_rows$RESISTANT == 1, "isolate", "isolates")
      resist_rows$verb_word <- ifelse(resist_rows$RESISTANT == 1, "was", "were")
      glue_data(resist_rows,
                "{RESISTANT} {isolate_word} {verb_word} predicted to be resistant to {antibiotic_fmt}")
    } else {
      character(0)
    }
    # build intermediate sentence fragments.
    inter_rows <- amr_summary_df %>% filter(INTERMEDIATE > 0)
    inter_text <- if (nrow(inter_rows) > 0) {
      inter_rows$antibiotic_fmt <- highlight_abx(inter_rows$antibiotic)
      inter_rows$isolate_word <- ifelse(inter_rows$INTERMEDIATE == 1, "isolate", "isolates")
      glue_data(inter_rows,
                "{INTERMEDIATE} {isolate_word} had predicted partial (intermediate) resistance to {antibiotic_fmt}")
    } else {
      character(0)
    }
    # mesh em all:
    all_fragments <- c(resist_text, inter_text)
    sentence <- paste(all_fragments, collapse = ", ")
    # final output:
    if(length(all_fragments) > 0) {
      cat(glue("> **AMR Summary:** {sentence}."), "\n")
    } else {
      cat("> **AMR Summary:** No predicted resistance detected in the dataset.\n")
    }
  } else {
    cat("> **AMR Summary:** Unable to process AMR data due to unexpected column structure.\n")
  }
} else {
  cat("> **AMR Summary:** No AMR data available.")
}
```

```{r amr-heatmap, echo=FALSE, message=FALSE, warning=FALSE, fig.width=9, fig.height=8}
# AMR HM:
if (!is.null(params$sample_data$value$amr)) {
  tryCatch({
    amr <- params$sample_data$value$amr
    exclude_cols <- c()
    meta_patterns <- c("genome.*name", "genome.*id", "library.*version", "version", "name", "id", "Genome Name", "Genome ID", "Library Version", "Version", "genome.name", "genome.id", "library.version", "Genome.Name", "Genome.Id", "Library.Version")
    for (col in names(amr)) {
      if (any(sapply(meta_patterns, function(pattern) grepl(pattern, col, ignore.case = TRUE)))) {
        exclude_cols <- c(exclude_cols, col)
      }
    }
    # making sure we have at least one name column for rownames.
    name_col <- NULL
    for (pattern in c("Genome Name", "Genome.Name", "genome.name", "name", "NAME")) {
      matches <- grep(pattern, names(amr), ignore.case = TRUE)
      if (length(matches) > 0) {
        name_col <- names(amr)[matches[1]]
        break
      }
    }
    # if no name column found, use first column.
    if (is.null(name_col)) {
      name_col <- names(amr)[1]
      message("No name column identified, using first column: ", name_col)
    } else {
      message("Using name column: ", name_col)
    }
    # remove name_col from exclude_cols, if it was added.
    exclude_cols <- setdiff(exclude_cols, name_col)
    message("Columns to exclude from visualisation: ", paste(exclude_cols, collapse=", "))
    # select only antibiotic columns.
    amr_clean <- amr %>%
      select(all_of(name_col), everything()) %>%
      select(-any_of(exclude_cols)) %>%
      column_to_rownames(var = name_col)
    # check if weve any antibiotic columns left
    if (ncol(amr_clean) == 0) {
      stop("No antibiotic columns found after excluding metadata columns")
    }
    message("Antibiotic columns retained: ", paste(names(amr_clean), collapse=", "))
    # rearrange order of antibiotics so frontline antibiotics are first.
    priority_columns_amr <- c("Doxycycline", "Azithromycin", "Ciprofloxacin", "Tetracycline")
    all_columns_amr <- colnames(amr_clean)
    remaining_columns_amr <- setdiff(all_columns_amr, priority_columns_amr)
    new_column_order_amr <- c(priority_columns_amr, remaining_columns_amr)
    amr_clean <- amr_clean[, new_column_order_amr]
    # convert to numeric.
    amr_numeric <- amr_clean
    for (col in names(amr_numeric)) {
      amr_numeric[[col]] <- case_when(
        toupper(as.character(amr_numeric[[col]])) == "RESISTANT" ~ 2,
        toupper(as.character(amr_numeric[[col]])) == "INTERMEDIATE" ~ 1,
        toupper(as.character(amr_numeric[[col]])) == "NOT_FOUND" ~ 0,
        TRUE ~ NA_real_
      )
    }
    # convert -> matrix.
    amr_numeric <- as.matrix(amr_numeric)
    present_vals     <- sort(unique(as.vector(amr_numeric[!is.na(amr_numeric)])))
    has_resistant    <- 2 %in% present_vals
    has_intermediate <- 1 %in% present_vals
    has_not_found    <- 0 %in% present_vals
    if (has_resistant && has_intermediate && has_not_found) {
      hm_colours <- c("#e0e0e0", "#ffd700", "#d32f2f"); hm_limits <- c(0, 2); override_colour <- NULL
    } else if (has_resistant && has_intermediate) {
      hm_colours <- c("#ffd700", "#d32f2f"); hm_limits <- c(1, 2); override_colour <- NULL
    } else if (has_resistant && has_not_found) {
      hm_colours <- c("#e0e0e0", "#d32f2f"); hm_limits <- c(0, 2); override_colour <- NULL
    } else if (has_intermediate && has_not_found) {
      hm_colours <- c("#e0e0e0", "#ffd700"); hm_limits <- c(0, 1); override_colour <- NULL
    } else if (has_resistant) {
      hm_colours <- c("#e0e0e0", "#ffd700", "#d32f2f"); hm_limits <- c(0, 2); override_colour <- "#d32f2f"
    } else if (has_intermediate) {
      hm_colours <- c("#e0e0e0", "#ffd700", "#d32f2f"); hm_limits <- c(0, 2); override_colour <- "#ffd700"
    } else {
      hm_colours <- c("#e0e0e0", "#ffd700", "#d32f2f"); hm_limits <- c(0, 2); override_colour <- "#e0e0e0"
    }
    # create heatmap:
    p <- heatmaply(
      amr_numeric,
      xlab = "Antibiotics",
      ylab = "Genomes",
      main = "AMR Profile",
      colors = hm_colours,
      limits = hm_limits,
      row_dend_left = FALSE,
      dendrogram = "none",
      showticklabels = c(TRUE, TRUE),
      grid_color = "white",
      hide_colorbar = TRUE,
      plot_width = NULL,
      plot_height = NULL,
      margins = c(60, 100, 40, 120)
    )
    if (!is.null(override_colour)) {
      p$x$data[[1]]$colorscale <- list(c(0, override_colour), c(1, override_colour))
    }
    # custom legend.
    p$x$layout$annotations <- c(
      p$x$layout$annotations,
      list(
        list(x = 1.02, y = 1.05, xref = "paper", yref = "paper", 
             text = "<b>Legend</b>", showarrow = FALSE, 
             xanchor = "left", font = list(size = 12)),
        list(x = 1.02, y = 0.95, xref = "paper", yref = "paper",
             text = "■", showarrow = FALSE, xanchor = "left",
             font = list(size = 20, color = "#d32f2f")),
        list(x = 1.05, y = 0.95, xref = "paper", yref = "paper",
             text = "Resistant", showarrow = FALSE, xanchor = "left",
             font = list(size = 11)),
        list(x = 1.02, y = 0.88, xref = "paper", yref = "paper",
             text = "■", showarrow = FALSE, xanchor = "left",
             font = list(size = 20, color = "#ffd700")),
        list(x = 1.05, y = 0.88, xref = "paper", yref = "paper",
             text = "Intermediate", showarrow = FALSE, xanchor = "left",
             font = list(size = 11)),
        list(x = 1.02, y = 0.81, xref = "paper", yref = "paper",
             text = "■", showarrow = FALSE, xanchor = "left",
             font = list(size = 20, color = "#e0e0e0")),
        list(x = 1.05, y = 0.81, xref = "paper", yref = "paper",
             text = "Not found", showarrow = FALSE, xanchor = "left",
             font = list(size = 11))
      )
    )
    p
  }, error = function(e) {
    message("Error in AMR heatmap creation: ", e$message)
    # fallback visualisation / message.
    cat("Unable to create AMR heatmap due to an error: ", e$message, 
        ". Please check the format of your AMR data.")
  })
} else {
  cat("No AMR profile data available.")
}


# print table.
if (!is.null(amr)) {
  amr <- params$sample_data$value$amr %>%
    clean_names()
  drop_cols <- intersect(c("genome_id", "version", "library_version"), names(amr))
  if (length(drop_cols) > 0) amr <- amr[, !names(amr) %in% drop_cols, drop = FALSE]
  if ("genome_name" %in% names(amr)) amr <- amr %>% rename(isolate = genome_name)
  amr_dt <- DT::datatable(
    amr,
    options = list(pageLength = 10, lengthMenu = list(c(10, 25, 50, 100, -1), c('10', '25', '50', '100', 'All')), scrollX = TRUE),
    caption = 'AMR Profile Table'
  )
  htmltools::browsable(
    htmltools::tagList(
      tags$div(class = "panel panel-default",
        tags$div(class = "panel-heading", role = "tab", id = "headingAMR",
          tags$h4(class = "panel-title",
            tags$a("📋 AMR Profile Table (click to expand)",
                   "data-toggle" = "collapse", href = "#collapseAMR", `aria-expanded` = "false", `aria-controls` = "collapseAMR")
          )
        ),
        tags$div(id = "collapseAMR", class = "panel-collapse collapse", role = "tabpanel", `aria-labelledby` = "headingAMR",
          tags$div(class = "panel-body", amr_dt)
        )
      )
    )
  )
} else {
  cat("No AMR data available to display in table format.")
}
```


```{r amr-concordance-summary-mid, results='asis', echo=FALSE}
# one-line summary about potential discordance. Full discordance table is in the level 1 report - the level 2 audience just wants to know if theres anything worth investigating.
.amr_data    <- params$sample_data$value$amr
.metadata_df <- params$metadata
.pheno_col_candidates <- c("amr_phenotype", "AMR_PHENOTYPE", "AMR.PHENOTYPE",
                            "amr.phenotype", "AMR PHENOTYPE", "AMR Phenotype",
                            "amr phenotype", "Amr Phenotype",
                            "PHENOTYPE", "phenotype", "Phenotype",
                            "AMR_PROFILE", "amr_profile",
                            "resistance_profile", "RESISTANCE_PROFILE",
                            "antimicrobial_phenotype", "ANTIMICROBIAL_PHENOTYPE")
.tested_col_candidates <- c("amr_phenotype_tested", "AMR_PHENOTYPE_TESTED",
                            "AMR.PHENOTYPE.TESTED", "amr.phenotype.tested")
.found_pheno_col  <- NULL
.found_tested_col <- NULL
if (!is.null(.metadata_df)) {
  for (cn in .pheno_col_candidates) {
    if (cn %in% names(.metadata_df)) { .found_pheno_col <- cn; break }
  }
  for (cn in .tested_col_candidates) {
    if (cn %in% names(.metadata_df)) { .found_tested_col <- cn; break }
  }
}
if (!is.null(.amr_data) && !is.null(.metadata_df) && !is.null(.found_pheno_col)) {
  tryCatch({
    conc <- build_concordance_table(.amr_data, .metadata_df,
                                    .found_pheno_col, .found_tested_col)
    smry <- summarise_concordance(conc)
    if (!is.null(smry) && smry$total > 0) {
      total_discordant <- smry$pheno_only + smry$geno_only + smry$partial
      cat(glue::glue(
        "\n> **AMR Concordance:** Phenotype and genotype calls agreed on ",
        "{format_pct_value(smry$pct)}% of antibiotic-isolate pairs ({smry$concordant}/{smry$total}). ",
        if (total_discordant > 0)
          glue::glue("{total_discordant} pair(s) showed full or partial discordance ",
                     "({smry$pheno_only + smry$geno_only} full, {smry$partial} partial/intermediate) ",
                     "and are flagged for review in the level 1 report.")
        else
          "No discordance detected.",
        if (!is.null(smry$not_assessable) && smry$not_assessable > 0)
          glue::glue(" {smry$not_assessable} further pair(s) were not assessable (no matching genotype data available).")
        else "",
        # same provenance disclosure as level 1, from the same shared helper so the two cannot drift apart.
        if (nzchar(describe_tested_provenance(smry)))
          glue::glue(" {describe_tested_provenance(smry)}")
        else "",
      ))
    }
  }, error = function(e) {
    message("Level 2 concordance summary failed: ", e$message)
  })
}
```

------------------------------------------------------------

## Contextual Phylogenetic Tree - Closest Relatives

> This tree was generated by Pathogenwatch. Pathogenwatch generates its .nwk (Newick) tree files using a combination of core genome distance calculations and a neighbor-joining algorithm. First, a core genome alignment is created for the selected genomes. Then, a distance matrix is calculated based on the number of differences normalised by the percentage of core genome matched (this is shown in the score matrix above). Finally, the neighbor-joining algorithm is applied to this distance matrix to construct the tree, which is then midpoint rooted. For more information on how this tree was created, please visit <a href="https://cgps.gitbook.io/pathogenwatch/technical-descriptions-of-analysis-tools/trees-clustering-and-context-search/core-genome-tree" target="_blank">Pathogenwatch/core-genome-tree</a>. 
>
> To generate this tree, one of two methods was chosen. One of the analysis isolates may have been analysed for its core genome clustering via cgMLST. A suitable clustering threshold was selected by clicking on the chart in the single genome report, including enough isolates to incorporate all of the analysis isolates as well as the isolates' closest relatives within the curated Vibriowatch dataset. From here, a collection of genetically similar contextual isolates may have been generated from genome clusters at the chosen threshold. A user may also have chosen the second method and created a custom collection with their own selectively chosen contextual isolates. The resulting tree (.nwk) and metadata table (.csv) for either approach were downloaded from Pathogenwatch for visualisation here. Analysis isolates are presented in yellow tree tips, whereas contextual isolates are presented as blue tips. Branches are coloured per isolation location, and a colour block indicating year of isolation can be seen adjacent to the tree. The scale bar at the base of the tree is based on SNP distance.
>
> It is important to note here that clinical isolates are the recommended option for building this tree. As the 7PET lineage is highly clonal, they have a much smaller SNP distance between themselves and other isolates already present in the database, allowing for more accurate sublineage determination. Environmental isolates that are non-7PET can be highly genetically diverse, and so can obscure the relationships between clinical 7PET isolates in a phylogenetic tree which, in turn, results in 7PET isolates being represented as a single vertical line in the tree.
>
> **⚠️ Interpreting SNP Distances in 7PET Isolates:** The *V. cholerae* 7PET lineage is highly clonal, with isolates recovered from the same outbreak commonly differing by 0-20 SNPs, and isolates separated by a few years of transmission commonly differing by 21-50 SNPs (see SNP distance interpretation guidance below the map). **If your 7PET isolates show median pairwise SNP distances ≥ 104 SNPs despite epidemiological links or temporal/geographic proximity, this may indicate sequencing quality issues rather than true genetic divergence.** Please examine the tree carefully: unusually long branches or inconsistencies between the phylogenetic clustering and epidemiological data may potentially suggest systematic sequencing errors. The 7PET lineage SNP matrix table (shown below) incorporates all isolates predicted to be 7PET lineage (PopPUNK cluster 1) - this may include all isolates within the dataset or else may only include a subset. This table displays the pairwise SNP difference between each of the 7PET isolates within the dataset. 7PET isolates with a SNP difference of ≥ 104 between themselves and another 7PET isolate will be flagged in red for easy identification. The SNP matrix table for all isolates, including 7PET and non-7PET isolates, is shown below the map in the Geographic Distribution & Genetic Relatedness section.

```{r phylo-helper-functions, echo=FALSE}
# helper function to find column names (used by multiple phylo chunks):
find_column <- function(df, possible_names) {
  # convert all to lowercase & remove special characters for comparison.
  df_names_clean <- tolower(gsub("[^a-z0-9]", "", names(df)))
  possible_names_clean <- tolower(gsub("[^a-z0-9]", "", possible_names))
  # first try exact match.
  df_names_lower <- tolower(names(df))
  possible_names_lower <- tolower(possible_names)
  for (name in possible_names_lower) {
    matches <- which(df_names_lower == name)
    if (length(matches) > 0) {
      return(names(df)[matches[1]])
    }
  }
  # ...then try cleaned match (removes spaces, dots, parentheses, etc).
  for (i in seq_along(possible_names_clean)) {
    matches <- which(df_names_clean == possible_names_clean[i])
    if (length(matches) > 0) {
      return(names(df)[matches[1]])
    }
  }
  # ...try a partial match.
  for (name in possible_names_lower) {
    matches <- grep(name, df_names_lower, fixed = TRUE)
    if (length(matches) > 0) {
      return(names(df)[matches[1]])
    }
  }
  return(NULL)
}


# helper function to get target isolates:
get_target_isolates <- function(df_metadata) {
  # trying different possible name columns.
  name_col <- find_column(df_metadata, c("name", "NAME", "genome_name", "Genome Name", "isolate", "id"))
  if (!is.null(name_col)) {
    return(df_metadata[[name_col]])
  }
  return(character(0))
}
```

```{r phylo-tree-qc-trimmed-isolates, results='asis', echo=FALSE, message=FALSE, warning=FALSE}
# check here for isolates that were excluded from the phylogenetic tree - this typically happens when users trim environmental or non-7PET isolates to improve tree resolution.
if (!is.null(params$metadata) && !is.null(params$tree_metadata)) {
  tryCatch({
    # get study isolates from both datasets.
    df_metadata_clean <- params$metadata %>% clean_names()
    tree_metadata_clean <- params$tree_metadata %>% clean_names()
    # find name columns in both datasets.
    study_name_col <- find_column(df_metadata_clean, c("name", "NAME", "genome_name", "Genome Name", "isolate", "id"))
    tree_name_col <- find_column(tree_metadata_clean, c("name", "NAME", "genome_name", "Genome Name", "isolate", "id"))
    if (!is.null(study_name_col) && !is.null(tree_name_col)) {
      # get lists of isolates.
      study_isolates_all <- df_metadata_clean[[study_name_col]]
      tree_isolates <- tree_metadata_clean[[tree_name_col]]
      # find isolates that are in study metadata but NOT in the tree.
      trimmed_isolates <- setdiff(study_isolates_all, tree_isolates)
      if (length(trimmed_isolates) > 0) {
        # get info about the trimmed isolates.
        trimmed_info <- df_metadata_clean %>%
          filter(.data[[study_name_col]] %in% trimmed_isolates)
        # try find additional columns for context.
        source_col <- find_column(trimmed_info, c("source", "SOURCE", "Source", "Sample source", "Sample Source", "isolation_source", "ISOLATION_SOURCE"))
        location_col <- find_column(trimmed_info, c("country", "COUNTRY", "isolation", "ISOLATION", "location", "LOCATION"))
        # try to get typing information, if avail, to identify non-7PET.
        typing_info <- NULL
        if (!is.null(params$sample_data$value$typing)) {
          typing_data <- params$sample_data$value$typing %>% clean_names()
          typing_name_col <- find_column(typing_data, 
                                        c("name", "NAME", "genome_name", "Genome Name", "isolate", "id"))
          if (!is.null(typing_name_col)) {
            typing_info <- typing_data %>%
              filter(.data[[typing_name_col]] %in% trimmed_isolates) %>%
              select(all_of(typing_name_col), 
                     any_of(c("vc", "VC", "Vc", "mlst_st", "MLST_ST")))
          }
        }
        # display the info box.
        cat('<div style="background-color: #fff3cd; border: 2px solid #ffc107; border-radius: 5px; padding: 15px; margin: 15px 0;">\n')
        cat('<h4 style="color: #856404; margin-top: 0;">ℹ️ Tree Composition Note: Excluded Isolates</h4>\n')
        cat('<p><strong>', length(trimmed_isolates), ' ', ifelse(length(trimmed_isolates) == 1, 'isolate', 'isolates'), '</strong> from your analysis dataset ',
            ifelse(length(trimmed_isolates) == 1, 'was', 'were'),
            ' not included in the phylogenetic tree below. ')
        cat('This is typically done to improve phylogenetic resolution when analysing highly clonal lineages such as <em>V. cholerae</em> 7PET.</p>\n')
        # explain the rationale in detail.
        cat('<p><strong>Rationale:</strong> Environmental isolates and non-7PET <em>V. cholerae</em> strains often exhibit substantial genetic diversity, ',
            'differing by hundreds to thousands of SNPs from clinical 7PET isolates. ')
        cat('When included in a phylogenetic tree with 7PET isolates (which can typically differ by roughly 0-20 SNPs within outbreaks), ',
            'these divergent genomes can compress the visual representation of fine-scale relationships among 7PET isolates, ',
            'reducing the ability to examine potential transmission chains. ')
        cat('Excluding these divergent isolates from the tree allows for better visualisation and interpretation of the clonal relationships ',
            'among epidemiologically relevant 7PET isolates.</p>\n')
        # listing the excluded isolates.
        cat('<details style="margin-top: 10px;">\n')
        cat('<summary style="cursor: pointer; color: #856404; font-weight: bold;">▶ Click to view excluded isolates</summary>\n')
        cat('<div style="margin-top: 10px; background-color: white; padding: 10px; border-radius: 3px;">\n')
        cat('<table style="width: 100%; border-collapse: collapse;">\n')
        cat('<tr style="background-color: #f8f9fa; border-bottom: 2px solid #dee2e6;">')
        cat('<th style="padding: 8px; text-align: left;">Isolate</th>')
        if (!is.null(source_col)) cat('<th style="padding: 8px; text-align: left;">Source</th>')
        if (!is.null(location_col)) cat('<th style="padding: 8px; text-align: left;">Location</th>')
        if (!is.null(typing_info) && "vc" %in% tolower(names(typing_info))) {
          cat('<th style="padding: 8px; text-align: left;">PopPUNK Cluster</th>')
        }
        cat('</tr>\n')
        for (i in 1:nrow(trimmed_info)) {
          isolate_name <- trimmed_info[[study_name_col]][i]
          cat('<tr style="border-bottom: 1px solid #dee2e6;">')
          cat('<td style="padding: 8px;"><strong>', isolate_name, '</strong></td>')
          if (!is.null(source_col)) {
            source_val <- trimmed_info[[source_col]][i]
            source_val <- ifelse(is.na(source_val) || source_val == "", "Unknown", source_val)
            cat('<td style="padding: 8px;">', source_val, '</td>')
          }
          if (!is.null(location_col)) {
            location_val <- trimmed_info[[location_col]][i]
            location_val <- ifelse(is.na(location_val) || location_val == "", "Unknown", location_val)
            cat('<td style="padding: 8px;">', location_val, '</td>')
          }
          if (!is.null(typing_info)) {
            vc_col_name <- find_column(typing_info, c("vc", "VC", "Vc"))
            if (!is.null(vc_col_name)) {
              typing_row <- typing_info %>% 
                filter(.data[[names(typing_info)[1]]] == isolate_name)
              if (nrow(typing_row) > 0) {
                vc_val <- typing_row[[vc_col_name]][1]
                vc_val <- ifelse(is.na(vc_val) || vc_val == "", "Unknown", vc_val)
                # highlighting non-7PET isolates.
                if (vc_val != "1" && vc_val != "Unknown" && !grepl("^1_", vc_val)) {
                  cat('<td style="padding: 8px;"><span style="color: #d32f2f; font-weight: bold;">VC', 
                      vc_val, ' (non-7PET)</span></td>')
                } else {
                  cat('<td style="padding: 8px;">VC', vc_val, '</td>')
                }
              } else {
                cat('<td style="padding: 8px;">Unknown</td>')
              }
            }
          }
          cat('</tr>\n')
        }
        cat('</table>\n')
        cat('</div>\n')
        cat('</details>\n')
        cat('<p style="margin: 10px 0 0 0; font-size: 0.9em; color: #856404;">')
        cat('<strong>Note:</strong> These isolates remain in your dataset and are included in all other analyses (assembly stats, AMR profiling, typing, etc.). ',
            'They are only excluded from the phylogenetic tree visualisation to enhance interpretability of 7PET lineage relationships.')
        cat('</p>\n')
        cat('</div>\n\n')
        cat('---\n\n')
      } else {
        # NO isolates were trimmed:
        cat('<div style="background-color: #d4edda; border: 2px solid #28a745; border-radius: 5px; padding: 15px; margin: 15px 0;">\n')
        cat('<h4 style="color: #155724; margin-top: 0;">✓ Complete Dataset Representation</h4>\n')
        cat('<p style="margin-bottom: 0;">All isolates from your analysis dataset are included in the phylogenetic tree below. ',
            'No isolates were excluded for tree optimisation.</p>\n')
        cat('</div>\n\n')
        cat('---\n\n')
      }
    } else {
      cat("\n\n> **Tree QC Note:** Unable to compare isolate lists due to missing name columns.\n\n")
    }
  }, error = function(e) {
    cat("\n\n**ERROR in tree QC check:** ", e$message, "\n\n")
  })
} else {
  cat("\n\n> **Tree QC Note:** Missing metadata - cannot perform comparison.\n\n")
}
```


```{r phylo-tree, echo=FALSE, message=FALSE, warning=FALSE, fig.width=9, fig.height=8}
# phylogenetic tree rendering:
tree <- params$tree_data
df_metadata <- params$metadata %>%
  prepare_metadata_for_report() %>%
  add_parsed_dates()
tree_metadata <- params$tree_metadata %>%
  clean_names()   


tree_metadata <- tree_metadata[, !duplicated(names(tree_metadata))]


# identify the key columns in tree_metadata:
tree_id_col   <- find_column(tree_metadata, c("genome_id", "Genome ID", "genome.id"))
tree_name_col <- find_column(tree_metadata, c("genome_name", "Genome Name", "genome.name", "name", "NAME"))


if (is.null(tree_id_col) && !is.null(tree_name_col)) {
  message("No Genome ID column found - using '", tree_name_col,
          "' as tree tip ID (new Metadata.csv format, v.82)")
  tree_id_col <- tree_name_col
}


message("tree_id_col   = ", tree_id_col)
message("tree_name_col = ", tree_name_col)


if (is.null(tree_id_col)) {
  cat("Cannot render tree: tree metadata does not contain a name or Genome ID column to match tree tip labels.")
} else {
  tree_metadata <- tree_metadata %>%
    rename(tree_tip_id = !!sym(tree_id_col))
  if (!is.null(tree_name_col) && tree_name_col != "genome_name" && tree_name_col != tree_id_col) {
    tree_metadata <- tree_metadata %>%
      rename(genome_name = !!sym(tree_name_col))
  }
  if (!"genome_name" %in% names(tree_metadata)) {
    tree_metadata <- tree_metadata %>%
      mutate(genome_name = tree_tip_id)
  }
  # identify study isolates:
  study_names    <- get_target_isolates(df_metadata)
  name_to_tip_id <- setNames(tree_metadata$tree_tip_id, tree_metadata$genome_name)
  target_isolates <- unique(na.omit(name_to_tip_id[study_names]))
  message("Study isolates found in tree_metadata: ", length(target_isolates), " of ", length(study_names))
  # enrich tree_metadata with study isolate data:
  location_col_study <- find_column(df_metadata, c("country", "COUNTRY", "isolation", "ISOLATION"))
  location_col_tree  <- find_column(tree_metadata, c("isolation", "country", "location"))
  if (!is.null(location_col_study) && !is.null(location_col_tree) && length(target_isolates) > 0) {
    study_loc_lookup <- setNames(df_metadata[[location_col_study]], name_to_tip_id[study_names])
    tree_metadata <- tree_metadata %>%
      mutate(
        !!location_col_tree := case_when(
          tree_tip_id %in% target_isolates &
            !is.na(study_loc_lookup[tree_tip_id]) ~ as.character(study_loc_lookup[tree_tip_id]),
          TRUE ~ as.character(.data[[location_col_tree]])
        )
      )
  }
  if (!is.null(location_col_tree) && location_col_tree != "isolation") {
    tree_metadata <- tree_metadata %>% rename(isolation = !!sym(location_col_tree))
  } else if (is.null(location_col_tree)) {
    tree_metadata$isolation <- "Unknown"
  }
  # dates:
  date_col_study <- find_column(df_metadata, c("date", "DATE", "Date", "year", "YEAR", "collection_date", "COLLECTION_DATE"))
  if (!is.null(date_col_study)) {
    df_metadata <- add_parsed_dates(df_metadata, date_col_study)
  } else {
    df_metadata$parsed_date <- as.Date(NA)
  }
  tree_date_col <- find_column(tree_metadata, c("DATE", "date", "Date", "DATE.1", "date.1", "collection_date", "year", "YEAR", "metadata_time_location_year"))
  if (!is.null(tree_date_col)) {
    tree_metadata <- add_parsed_dates(tree_metadata, tree_date_col)
  } else {
    tree_metadata$parsed_date <- as.Date(NA)
  }
  if (length(target_isolates) > 0 && "parsed_date" %in% names(df_metadata)) {
    study_date_lookup <- setNames(df_metadata$parsed_date, name_to_tip_id[study_names])
    tree_metadata <- tree_metadata %>%
      mutate(
        parsed_date = case_when(
          tree_tip_id %in% target_isolates &
            !is.na(study_date_lookup[tree_tip_id]) ~ study_date_lookup[tree_tip_id],
          TRUE ~ parsed_date
        )
      )
  }
  tree_metadata <- tree_metadata %>%
    mutate(date = if_else(!is.na(parsed_date), format(parsed_date, "%Y"), "Unknown"))
  # source:
  source_col_study <- find_sample_source_column(df_metadata)
  if (!is.null(source_col_study) && length(target_isolates) > 0) {
    study_src_lookup <- setNames(df_metadata[[source_col_study]], name_to_tip_id[study_names])
    if (!"source_detailed" %in% names(tree_metadata)) tree_metadata$source_detailed <- NA_character_
    tree_metadata <- tree_metadata %>%
      mutate(
        source_detailed = case_when(
          tree_tip_id %in% target_isolates &
            !is.na(study_src_lookup[tree_tip_id]) ~ study_src_lookup[tree_tip_id],
          TRUE ~ source_detailed
        )
      )
  }
  # the 2 study-only panel fields each live in their own column, read directly by the tooltip below rather than through
  # find_column() - whose substring fallback resolved Source to LibrarySource ("GENOMIC"), & the AMR phenotype to the
  # contextual Metadata.csv's own amr phenotype column, which is empty for every study isolate.
  if (!"source_detailed" %in% names(tree_metadata))     tree_metadata$source_detailed     <- NA_character_
  if (!"amr_phenotype_study" %in% names(tree_metadata)) tree_metadata$amr_phenotype_study <- NA_character_
  # AMR phenotype for the study isolates, carried over from the private metadata the same way the date & source are.
  amr_col_study <- find_amr_phenotype_column(df_metadata)
  if (!is.null(amr_col_study) && length(target_isolates) > 0) {
    study_amr_lookup <- setNames(as.character(df_metadata[[amr_col_study]]), name_to_tip_id[study_names])
    tree_metadata <- tree_metadata %>%
      mutate(
        amr_phenotype_study = case_when(
          tree_tip_id %in% target_isolates &
            !is.na(study_amr_lookup[tree_tip_id]) ~ study_amr_lookup[tree_tip_id],
          TRUE ~ amr_phenotype_study
        )
      )
  }
  # PopPUNK lineage + Geno7PET sublineage for the tooltip: tart from whatever the contextual Metadata.csv carried, then overwrite for the study isolates from the uploaded typing file. Both are formatted by the shared utils.R helpers, so a cluster or class displays identically wherever it appears.
  tree_metadata$poppunk_lineage_display     <- "Not available"
  tree_metadata$geno7pet_sublineage_display <- "Not available"
  tree_vc_col  <- find_poppunk_lineage_column(tree_metadata)
  tree_sub_col <- find_geno7pet_sublineage_column(tree_metadata)
  if (!is.null(tree_vc_col)) {
    tree_metadata$poppunk_lineage_display <- poppunk_lineage_label(tree_metadata[[tree_vc_col]])
  }
  if (!is.null(tree_sub_col)) {
    # gated on the isolates own PopPUNK cluster - Geno7PET only applies inside 7PET, so a non-VC1 tip reads "Not applicable (non-7PET)".
    tree_metadata$geno7pet_sublineage_display <- geno7pet_sublineage_label(
      tree_metadata[[tree_sub_col]],
      if (!is.null(tree_vc_col)) tree_metadata[[tree_vc_col]] else NULL
    )
  }
  study_lineage_calls <- lineage_calls_for_isolates(tree_metadata$genome_name,
                                                    params$sample_data$value$typing)
  has_study_vc <- study_lineage_calls$poppunk_lineage != "Not available"
  tree_metadata$poppunk_lineage_display[has_study_vc] <- study_lineage_calls$poppunk_lineage[has_study_vc]
  has_study_sub <- study_lineage_calls$geno7pet_sublineage != "Not available"
  tree_metadata$geno7pet_sublineage_display[has_study_sub] <- study_lineage_calls$geno7pet_sublineage[has_study_sub]
  message("Tree tooltips: PopPUNK lineage resolved for ", sum(tree_metadata$poppunk_lineage_display != "Not available"),
          " tips, Geno7PET sublineage for ", sum(tree_metadata$geno7pet_sublineage_display != "Not available"), " tips")
  # deduplicate and prune:
  tree_metadata <- tree_metadata %>%
    mutate(non_na_count = rowSums(!is.na(.))) %>%
    group_by(tree_tip_id) %>%
    slice_max(order_by = non_na_count, n = 1, with_ties = FALSE) %>%
    ungroup() %>%
    select(-non_na_count) %>%
    as.data.frame()
  tips_to_drop <- setdiff(tree$tip.label, tree_metadata$tree_tip_id)
  if (length(tips_to_drop) > 0) {
    message("Dropping ", length(tips_to_drop), " tips with no metadata entry")
    tree <- drop.tip(tree, tips_to_drop)
  }
  if (is.null(tree) || length(tree$tip.label) == 0) {
    cat("No tree tips remain after matching against metadata - cannot render tree.")
  } else {
    if (!"isolation" %in% names(tree_metadata)) tree_metadata$isolation <- "Unknown"
    if (!"date"      %in% names(tree_metadata)) tree_metadata$date      <- "Unknown"
    # build plot data:
    tree_metadata <- tree_metadata %>%
      rename(label = tree_tip_id) %>%
      mutate(
        highlight = if_else(label %in% target_isolates, "Study Isolate", "Contextual Isolate"),
        display_name = if_else(
          "genome_name" %in% names(.) &
            !is.na(.data[["genome_name"]]) &
            .data[["genome_name"]] != "",
          .data[["genome_name"]],
          label
        ),
        # a study isolate gets the full annotation; a contextual isolate gets only what the contextual Metadata.csv
        # actually holds for it - name, location & year. an empty field is left out rather than printed as NA.
        tooltip = if_else(
          label %in% target_isolates,
          paste0(
            "Isolate: ",  display_name, "<br>",
            "Location: ", .or_unknown(isolation), "<br>",
            "Year: ",     .or_unknown(date), "<br>",
            "PopPUNK lineage: ", poppunk_lineage_display, "<br>",
            "Geno7PET sublineage: ", geno7pet_sublineage_display,
            if_else(is.na(source_detailed) | trimws(source_detailed) == "", "",
                    paste0("<br>Source: ", source_detailed)),
            if_else(is.na(amr_phenotype_study) | trimws(amr_phenotype_study) == "", "",
                    paste0("<br>AMR phenotype: ", amr_phenotype_study))
          ),
          paste0(
            "Isolate: ",  display_name, "<br>",
            "Location: ", .or_unknown(isolation), "<br>",
            "Year: ",     .or_unknown(date)
          )
        ),
        date      = as.factor(ifelse(is.na(date)      | date      == "", "Unknown", date)),
        isolation = as.factor(ifelse(is.na(isolation) | isolation == "", "Unknown", isolation))
      )
    # join isolation values onto every node (tips + internal) for branch colouring.
    tree_tbl <- as_tibble(tree) %>%
      left_join(tree_metadata %>% select(label, isolation), by = "label")
    # propagate isolation up the tree by majority-vote.
    for (nd in rev(tree_tbl$node)) {
      if (is.na(tree_tbl$isolation[tree_tbl$node == nd])) {
        children   <- tree_tbl$node[tree_tbl$parent == nd]
        child_isos <- tree_tbl$isolation[tree_tbl$node %in% children]
        child_isos <- child_isos[!is.na(child_isos)]
        if (length(child_isos) > 0) {
          iso_counts <- table(child_isos)
          majority   <- names(which.max(iso_counts))
          tree_tbl$isolation[tree_tbl$node == nd] <- majority
        }
      }
    }
    # render:
    tree_metadata_plot <- tree_metadata %>%
      select(label, any_of(c("highlight", "display_name", "isolation", "date", "parsed_date", "tooltip", "source_detailed", "amr_phenotype"))) %>%
      as.data.frame()
    tree_plot <- ggtree(tree, layout = "rectangular") %<+% tree_metadata_plot
    branch_df <- tree_tbl %>%
      select(node, branch_isolation = isolation) %>%
      as.data.frame()
    tree_plot <- tree_plot %<+% branch_df
    unique_isolations <- unique(na.omit(tree_plot$data$branch_isolation))
    country_palette <- if (length(unique_isolations) > 0) {
      setNames(colorRampPalette(brewer.pal(min(8, length(unique_isolations)), "Set3"))(length(unique_isolations)), unique_isolations)
    } else { c("Unknown" = "grey") }
    tip_points <- tree_plot$data %>%
      filter(isTip) %>%
      mutate(tooltip = tree_metadata_plot$tooltip[match(label, tree_metadata_plot$label)], data_id = label
      )
    p <- tree_plot +
      geom_tree(aes(color = branch_isolation)) +
      scale_color_manual(values = country_palette, name = "Isolation Location")
    p <- p + new_scale_color()
    p <- p + ggiraph::geom_point_interactive(
      data = tip_points,
      aes(x = x, y = y, color = highlight, tooltip = tooltip, data_id = data_id),
      size = 1
    ) +
      scale_color_manual(
        values = c("Study Isolate" = "#eaff00", "Contextual Isolate" = "#036B99"),
        name = "Isolate Type"
      )
    # year annotation block.
    if ("date" %in% names(tree_metadata_plot) &&
        any(tree_metadata_plot$date != "Unknown" & !is.na(tree_metadata_plot$date))) {
      anno_date   <- tree_metadata_plot %>% select(label, date) %>% column_to_rownames("label")
      unique_dates <- unique(na.omit(anno_date$date))
      unique_dates <- unique_dates[unique_dates != "Unknown"]
      if (length(unique_dates) > 1) {
        year_palette <- setNames(
          colorRampPalette(brewer.pal(min(8, length(unique_dates)), "Set2"))(length(unique_dates)),
          unique_dates
        )
        p <- gheatmap(p, anno_date, offset = 2.5, width = 0.2,
                      colnames_position = "top", colnames_angle = 90,
                      font.size = 2.5, hjust = 0)
        attr(p, "mapping") <- ggplot2::aes()
        p <- p +
          scale_fill_manual(
            values = year_palette, name = "Year",
            guide  = guide_legend(ncol = 4, title.position = "top",
                                  keysize = 0.8, override.aes = list(size = 2))
          )
      }
    }
    p <- p + theme_tree2() +
      theme(
        legend.position  = "right",
        legend.title     = element_text(size = 9),
        legend.text      = element_text(size = 8),
        legend.key.size  = unit(0.5, "lines"),
        legend.box       = "vertical",
        legend.margin    = margin(0, 0, 0, 0),
        legend.spacing   = unit(0.25, "cm")
      )
    girafe(ggobj = p,
           font_set = girafe_font_set(),
           options = list(
             opts_zoom(max = 5),
             opts_hover(css = "fill:orange;r:4pt;"),
             opts_tooltip(opacity = 0.9)
           ))
  }
}
```


```{r sevenPET-snp-matrix, results='asis', echo=FALSE, message=FALSE, warning=FALSE}
# 7PET-specific SNP distance matrix.
if (!is.null(params$sample_data$value$snp_matrix) && !is.null(params$sample_data$value$typing)) {
  # load data.
  snp_matrix <- params$sample_data$value$snp_matrix
  df_typing <- params$sample_data$value$typing %>% clean_names()
  # find VC column (PopPUNK cluster).
  vc_col_name <- NULL
  possible_vc_names <- c("vc", "VC", "Vc", "vC")
  for (col_name in possible_vc_names) {
    if (col_name %in% names(df_typing)) {
      vc_col_name <- col_name
      break
    }
  }
  if (!is.null(vc_col_name)) {
    # identify all 7PET isolates - these have VC = "1" or contain "1" in merged clusters like "1_983".
    pet_isolates <- df_typing %>%
      filter(!is.na(.data[[vc_col_name]])) %>%
      filter(
        .data[[vc_col_name]] == "1" | 
        .data[[vc_col_name]] == "VC1" |
        grepl("^1_", as.character(.data[[vc_col_name]]))
      )
    # get isolate names.
    name_col <- NULL
    possible_name_cols <- c("name", "NAME", "genome_name", "Genome Name", "genome.name", "isolate", "id")
    for (col in possible_name_cols) {
      if (col %in% names(pet_isolates)) {
        name_col <- col
        break
      }
    }
    if (!is.null(name_col) && nrow(pet_isolates) > 0) {
      pet_names <- pet_isolates[[name_col]]
      if (is.data.frame(snp_matrix) && ncol(snp_matrix) > 1) {
        # first column is usually isolate names.
        isolate_col <- names(snp_matrix)[1]
        # filter SNP matrix to include only 7PET isolates.
        pet_snp_matrix <- snp_matrix %>%
          filter(.data[[isolate_col]] %in% pet_names) %>%
          select(all_of(isolate_col), any_of(pet_names))
        # ensure rows and columns are in SAME order so diagonal shows 0s.
        row_order <- pet_snp_matrix[[isolate_col]]
        col_order <- c(isolate_col, row_order)
        col_order <- col_order[col_order %in% names(pet_snp_matrix)]
        pet_snp_matrix <- pet_snp_matrix %>% select(all_of(col_order))
        if (nrow(pet_snp_matrix) > 0 && ncol(pet_snp_matrix) > 1) {
          # create datatable w/ conditional formatting for high SNP distances - using DTs formatStyle to highlight cells with SNP distance >= 104 in red.
          pet_snp_dt <- DT::datatable(
            pet_snp_matrix,
            options = list(
              pageLength = 10, 
              scrollX = TRUE,
              autoWidth = FALSE
            ),
            caption = '7PET Lineage SNP Distance Matrix - Quality Control'
          ) %>%
            DT::formatStyle(
              columns = names(pet_snp_matrix)[-1],  
              valueColumns = names(pet_snp_matrix)[-1],
              backgroundColor = DT::styleInterval(
                cuts = c(103.999),      
                values = c('white', '#ffcccc')  
              ),
              color = DT::styleInterval(
                cuts = c(103.999),
                values = c('black', '#8b0000') 
              ),
              fontWeight = DT::styleInterval(
                cuts = c(103.999),
                values = c('normal', 'bold') 
              )
            )
          # show the table w/ warning box if any high SNP distances are detected.
          high_snp_count <- sum(as.matrix(pet_snp_matrix[, -1]) >= 104, na.rm = TRUE) / 2  # divide by 2 because the matrix is symmetric.
          if (high_snp_count > 0) {
            cat('<div style="background-color: #fff3cd; border: 2px solid #ffeaa7; border-radius: 5px; padding: 15px; margin: 15px 0;">')
            cat('<h4 style="color: #856404; margin-top: 0;">⚠️ 7PET Isolate Quality Alert</h4>')
            cat('<p><strong>High SNP distances detected between 7PET isolates.</strong></p>')
            cat('<p>The 7PET lineage is highly clonal. ')
            cat('<strong style="color: #d32f2f;">Pairwise distances ≥ 104 SNPs (shown in red below)</strong> between 7PET isolates may indicate sequencing quality issues rather than true genetic divergence.</p>')
            cat('<p style="margin-bottom: 0;"><strong>Recommendation:</strong> Review assembly quality for flagged isolates. Consider validating findings through independent methods/workflows before drawing conclusions about transmission relationships.</p>')
            cat('</div>')
          } else {
            cat('<div style="background-color: #d4edda; border: 2px solid #c3e6cb; border-radius: 5px; padding: 15px; margin: 15px 0;">')
            cat('<h4 style="color: #155724; margin-top: 0;">✓ 7PET SNP Distances Within Expected Range</h4>')
            cat('<p style="margin-bottom: 0;">All pairwise SNP distances between suspected 7PET isolates within this dataset (either PopPUNK cluster 1, or merged PopPUNK cluster containing 1_) are <104, consistent with expected clonal diversity for this lineage.</p>')
            cat('</div>')
          }
          # display table.
          htmltools::browsable(
            htmltools::tagList(
              tags$div(class = "panel panel-default",
                tags$div(class = "panel-heading", role = "tab", id = "heading7petsnp",
                  tags$h4(class = "panel-title",
                    tags$a("📋 7PET Lineage SNP Distance Matrix (click to expand)",
                           "data-toggle" = "collapse", href = "#collapse7petsnp", `aria-expanded` = "false", `aria-controls` = "collapse7petsnp")
                  )
                ),
                tags$div(id = "collapse7petsnp", class = "panel-collapse collapse", role = "tabpanel", `aria-labelledby` = "heading7petsnp",
                  tags$div(class = "panel-body", 
                    tags$p(style = "margin-bottom: 10px;", 
                      tags$strong("Legend: "),
                      "SNP distances ",
                      tags$span(style = "color: #8b0000; font-weight: bold; background-color: #ffcccc; padding: 2px 6px; border-radius: 3px;", "≥ 104 are flagged in red"),
                      " as they may indicate sequencing quality issues in this highly clonal lineage."
                    ),
                    pet_snp_dt
                  )
                )
              )
            )
          )
        } else {
          cat("7PET isolates identified, but insufficient SNP matrix data available for pairwise distance analysis.")
        }
      } else {
        cat("SNP matrix format not recognised for 7PET filtering.")
      }
    } else {
      cat("No 7PET isolates identified in this dataset based on PopPUNK cluster analysis.")
    }
  } else {
    cat("PopPUNK cluster (VC) column not found in typing data - cannot identify 7PET isolates.")
  }
} else {
  if (is.null(params$sample_data$value$snp_matrix)) {
    cat("No SNP Matrix data available for 7PET-specific analysis.")
  } else if (is.null(params$sample_data$value$typing)) {
    cat("No typing data available to identify 7PET isolates.")
  }
}
```

```{r tree_table, results='asis', echo=FALSE, message=FALSE, warning=FALSE}
# print datatable:
if (!is.null(tree_metadata)) {
  tree_dt <- DT::datatable(
    head(tree_metadata, 500),
    options = list(pageLength = 10, lengthMenu = list(c(10, 25, 50, 100, -1), c('10', '25', '50', '100', 'All')), scrollX = TRUE),
    caption = 'Contextual Tree Metadata Table'
  )
  htmltools::browsable(
    htmltools::tagList(
      tags$div(class = "panel panel-default",
        tags$div(class = "panel-heading", role = "tab", id = "headingTree",
          tags$h4(class = "panel-title",
            tags$a("📋 Contextual Tree Metadata Table (click to expand)",
                   "data-toggle" = "collapse", href = "#collapseTree", `aria-expanded` = "false", `aria-controls` = "collapseTree")
          )
        ),
        tags$div(id = "collapseTree", class = "panel-collapse collapse", role = "tabpanel", `aria-labelledby` = "headingTree",
          tags$div(class = "panel-body", tree_dt)
        )
      )
    )
  )
} else {
  cat("No tree metadata available to display in table format.")
}
```

---------------------------------------------------

## Geographic Distribution & Genetic Relatedness

> This interactive map visualises the geographic distribution of isolates alongside their pairwise genetic relatedness (toggle on/off), based on SNP distances. Each point represents a sequenced isolate, coloured by its frontline antimicrobial resistance (AMR) score (full description below). Dashed lines connect pairs of isolates that are deemed closely-related (SNP distance ≤ 20), with line colour intensity reflecting the degree of similarity - darker coloured lines indicate closer relationships whereas lighter coloured lines indicate more distant relationships. Pathogenwatch creates SNP difference matrices by first defining a species-specific core genome using curated gene libraries, then identifying these core genes in each isolate using BLAST searches. The system compares variant positions from all pairs of core gene sets between assemblies, counting SNPs to generate a downloadable pairwise difference matrix that is normalised by the relative proportion of the core present. For more information on how the SNP distances were calculated, please refer to the following documentation: <a href="https://cgps.gitbook.io/pathogenwatch/technical-descriptions-of-analysis-tools/trees-clustering-and-context-search/core-genome-tree" target="_blank">Pathogenwatch/core-genome-tree</a>.  
>
> **AMR classification on this map:** isolates are coloured by the **Frontline AMR Score**, an objective 0-3 value calculated solely from predicted resistance to the 3 GTFCC frontline antibiotics (doxycycline, azithromycin, ciprofloxacin), from the uploaded Antibiotics.csv data - this is a genomic report card, so the map does not use laboratory-observed phenotype data, or any other antibiotic, for this score, even where phenotype data has been supplied in the private metadata. Any phenotype data provided is instead compared against these genomic predictions in the separate phenotype-genotype concordance section, so you can check whether your laboratory results agree with Pathogenwatch's genomic predictions.
>
> Please refer to the AMR heatmap for predicted AMR information and the AMR resistance criteria described below the map. Additionally, isolates with identical geocoordinates have had jittering applied to separate overlapping points.
>
> **Interpretation of SNP distances in *V. cholerae* 7PET outbreak isolates:** The *V. cholerae* 7PET lineage evolves clonally with an estimated molecular clock. Numerous studies have estimated the substitution rate to be approximately 5.7-8.3 x 10^-7 substitutions per site per year, corresponding to an accumulation of roughly 1–4 SNPs per core genome per year [5-7].
>
> Interpretation of pairwise SNP distances between isolates may provide insight into the likely timing of divergence between them. Pairs of isolates differing by 0–2 SNPs may be suggestive of recent transmission. Distances of 3–5 SNPs could be suggestive of transmission within approximately one year. Distances of 6–10 SNPs may represent older transmission events. Distances of 11–20 SNPs may be consistent with divergence over several years. Distances of 21–50 SNPs may reflect divergence over a longer period, or separate introductions of related strains. Distances greater than 50 SNPs may reflect distinct sub-lineages or unrelated introductions [5-7]. These ranges describe what a given genetic distance may be consistent with; they cannot on their own establish whether two isolates are epidemiologically linked, which requires case and exposure data.
>
> These thresholds should be viewed as guidelines rather than strict cutoffs, as natural variation, recombination, and sequencing noise may affect SNP distances. In this analysis, these benchmarks are used to contextualise observed genomic relationships and support epidemiological interpretations.
>
> **Important Viewing Instructions:** If multiple isolates are collected from the same location, they may appear as overlapping points on the map. Please zoom in sufficiently on each geographic cluster to visualise all individual isolates and their respective Frontline AMR Scores.

```{r isolate-map, echo=FALSE, message=FALSE, warning=FALSE, fig.width=9, fig.height=8}
if (!is.null(params$sample_data$value$snp_matrix) && 
    !is.null(df_metadata) && 
    all(c("longitude", "latitude") %in% names(df_metadata))) {
  tryCatch({
    snp_matrix <- params$sample_data$value$snp_matrix
    # handle different SNP matrix formats - need to preserve the actual isolate names.
    if (is.data.frame(snp_matrix) && ncol(snp_matrix) > 1) {
      # grab the row names before we do anything else - these are our isolate IDs.
      row_names <- if (!is.null(rownames(snp_matrix)) && rownames(snp_matrix)[1] != "1") {
        rownames(snp_matrix)
      } else {
        # if row names arent set, use the first column values.
        snp_matrix[[1]]
      }
      # and now convert to a proper matrix, dropping the ID column, if it exists.
      snp_matrix <- as.matrix(snp_matrix[, -1])
      # set both row & column names to match our isolate IDs.
      rownames(snp_matrix) <- row_names
      colnames(snp_matrix) <- row_names
    }
    # resolve AMR resistance via the single shared helper - genotype (predicted) only, with no local recomputation.
    df_metadata <- resolve_amr_resistance(df_metadata)
    message("Distinct AMR_RESISTANCE_SCORE values: ", paste(unique(df_metadata$AMR_RESISTANCE_SCORE), collapse=", "))
    # adding small random offsets to points that share the same coordinates - JITTERING - this prevents them from stacking on top of each other on the map.
    df_metadata_jittered <- df_metadata %>%
      group_by(latitude, longitude) %>%
      mutate(
        count_at_location = n(),
        position_in_group = row_number() - 1
      ) %>%
      ungroup() %>%
      mutate(
        # ONLY jitter if multiple isolates are at the same spot.
        latitude_adj = ifelse(count_at_location > 1,
                             latitude + runif(n(), -0.003, 0.003),
                             latitude),
        longitude_adj = ifelse(count_at_location > 1,
                              longitude + runif(n(), -0.003, 0.003),
                              longitude)
      )
    # create a source_display column:
    source_display_col <- NULL
    for (candidate in c("source_detailed", "SOURCE (DETAILED)", "SOURCE", "source", "Sample source", "Sample Source", "isolation_source", "ISOLATION_SOURCE")) {
      if (candidate %in% names(df_metadata_jittered) &&
          !all(is.na(df_metadata_jittered[[candidate]]))) {
        source_display_col <- candidate
        break
      }
    }
    df_metadata_jittered$source_display <- if (!is.null(source_display_col)) {
      df_metadata_jittered[[source_display_col]]
    } else {
      NA_character_
    }
    # figure out which column contains our isolate names - need to check both lowercase and uppercase versions.
    if ("name" %in% names(df_metadata_jittered)) {
      name_col <- "name"
    } else if ("NAME" %in% names(df_metadata_jittered)) {
      name_col <- "NAME"
    } else {
      stop("Critical error: Neither 'name' nor 'NAME' column found in metadata. Cannot link isolates to SNP data.")
    }
    # console message.
    message("Using '", name_col, "' column for isolate identification")
    # PopPUNK lineage + Geno7PET sublineage for the marker popups, via the same utils.R helper the tree tooltips use.
    map_lineage_calls <- lineage_calls_for_isolates(df_metadata_jittered[[name_col]],
                                                    params$sample_data$value$typing)
    df_metadata_jittered$poppunk_lineage_display     <- map_lineage_calls$poppunk_lineage
    df_metadata_jittered$geno7pet_sublineage_display <- map_lineage_calls$geno7pet_sublineage
    # convert SNP matrix to long format & filter to only close relationships (≤20 SNPs).
    snp_long_filtered <- as.data.frame(snp_matrix) %>%
      rownames_to_column("Isolate1") %>%
      pivot_longer(-Isolate1, names_to = "Isolate2", values_to = "SNP_Distance") %>%
      filter(Isolate1 != Isolate2, SNP_Distance <= 20)
    # remove dupe pairs (e.g., keep only A-B, not both A-B and B-A).
    snp_long_filtered <- snp_long_filtered %>%
      rowwise() %>%
      mutate(pair_id = paste(sort(c(Isolate1, Isolate2)), collapse = "_")) %>%
      ungroup() %>%
      distinct(pair_id, .keep_all = TRUE) %>%
      select(-pair_id)
    # console message.
    message("Found ", nrow(snp_long_filtered), " SNP pairs with distance ≤ 20")
    # quick debugging check - make sure SNP names match metadata names.
    snp_names_sample <- head(unique(c(snp_long_filtered$Isolate1, snp_long_filtered$Isolate2)), 3)
    metadata_names_sample <- head(df_metadata_jittered[[name_col]], 3)
    message("Sample SNP isolate names: ", paste(snp_names_sample, collapse=", "))
    message("Sample metadata names: ", paste(metadata_names_sample, collapse=", "))
    # join SNP pairs w/ metadata to get coordinates for each isolate - this is where things often fail if names dont match exactly!
    edges_filtered <- snp_long_filtered %>%
      left_join(df_metadata_jittered, by = c("Isolate1" = name_col)) %>%
      rename(lat1 = latitude_adj, lon1 = longitude_adj) %>%
      left_join(df_metadata_jittered, by = c("Isolate2" = name_col)) %>%
      rename(lat2 = latitude_adj, lon2 = longitude_adj) %>%
      filter(!is.na(lat1) & !is.na(lat2))
    message("Successfully created ", nrow(edges_filtered), " edges with coordinates")
    # if weve SNP pairs but no edges, the join failed...
    if (nrow(snp_long_filtered) > 0 && nrow(edges_filtered) == 0) {
      warning("SNP pairs exist but NO edges were created! This means isolate names in the SNP matrix don't match names in metadata.")
      warning("Check for: extra spaces, different capitalisation, or different naming formats")
    }
    # set our max SNP distance threshold to 20.
    max_snp_distance <- 20
    # colour palette for the transmission links (darker = closer relationship).
    pal_snp <- colorNumeric("inferno", domain = c(0, 20), reverse = FALSE)
    # tracking where our AMR data came from for the legend.
    amr_source_present <- unique(na.omit(df_metadata_jittered$AMR_RESISTANCE_SOURCE))
    risk_source <- if (length(amr_source_present) == 1 && amr_source_present == "OBSERVED") {
      "based on observed (phenotype) data"
    } else if (length(amr_source_present) == 1 && amr_source_present == "PREDICTED") {
      "based on genotypic predictions"
    } else {
      "based on available AMR data"
    }
    # starting to build our map.
    map <- leaflet(df_metadata_jittered) %>%
      addProviderTiles(providers$OpenStreetMap.HOT)
    # add the SNP distance lines as ONE vectorised addPolylines() call rather than one call per edge - multiple lines are split out of a
    # single call by putting an NA between each edges two points. Leaflet still makes a separate layer per edge with its own layerId,
    # colour and popup; only the JSON encoding changes, which is what keeps the file size down on datasets with many links.
    if (nrow(edges_filtered) > 0) {
      # dynamically setting link width based on density - more links --> thinner lines to reduce clutter.
      link_base_width <- ifelse(nrow(edges_filtered) > 100, 2, 3)
      link_hover_width <- link_base_width + 2  # hover width is always +2 from base.
      message("Number of SNP links: ", nrow(edges_filtered), " - Using base width: ", link_base_width)
      # round to 5 dp (~1 m) before encoding - leaflet would otherwise write full float64 precision for already-jittered coordinates,
      # which on a dense dataset costs ~0.5 MB at a resolution no reader can perceive.
      snp_link_lng <- round(as.vector(rbind(edges_filtered$lon1, edges_filtered$lon2, NA)), 5)
      snp_link_lat <- round(as.vector(rbind(edges_filtered$lat1, edges_filtered$lat2, NA)), 5)
      snp_link_relationship <- case_when(
        edges_filtered$SNP_Distance <= 2 ~ "Very closely related",
        edges_filtered$SNP_Distance <= 5 ~ "Closely related",
        edges_filtered$SNP_Distance <= 15 ~ "Related",
        edges_filtered$SNP_Distance <= 30 ~ "Distantly related",
        TRUE ~ "Distant"
      )
      map <- map %>% addPolylines(
        lng = snp_link_lng,
        lat = snp_link_lat,
        color = pal_snp(edges_filtered$SNP_Distance),
        weight = link_base_width,
        opacity = 0.6,
        dashArray = "3",  # makes the line dashed.
        group = "SNP Links",
        layerId = paste0("snp_link_", seq_len(nrow(edges_filtered))),
        popup = paste0(
          "<strong>SNP Link</strong><br>",
          "<strong>Isolate 1:</strong> ", edges_filtered$Isolate1, "<br>",
          "<strong>Isolate 2:</strong> ", edges_filtered$Isolate2, "<br>",
          "<strong>SNP Distance:</strong> ", edges_filtered$SNP_Distance, "<br>",
          "<strong>Relationship:</strong> ", snp_link_relationship
        )
      )
    } else {
      message("No SNP links to display on map")
    }
    # popup text for the Frontline AMR Score. AMR_RESISTANCE_LABEL already carries the "X/3" and the per-antibiotic breakdown, so strip
    # its "Frontline AMR Score: " lead-in and let the popup supply its own bold heading.
    amr_popup_text <- ifelse(
      is.na(df_metadata_jittered$AMR_RESISTANCE_SCORE),
      "Not available (no AMR genotype data)",
      sub("^Frontline AMR Score: ", "", df_metadata_jittered$AMR_RESISTANCE_LABEL)
    )
    # add markers for each isolate location WITH UNIQUE IDs.
    map <- map %>%
      addCircleMarkers(
        lng = ~longitude_adj,
        lat = ~latitude_adj,
        layerId = ~df_metadata_jittered[[name_col]],
        popup = ~paste0(
          "<strong>Isolate:</strong> ", df_metadata_jittered[[name_col]], "<br>",
          "<strong>Date:</strong> ", df_metadata_jittered$date, "<br>",
          "<strong>PopPUNK lineage:</strong> ", df_metadata_jittered$poppunk_lineage_display, "<br>",
          "<strong>Geno7PET sublineage:</strong> ", df_metadata_jittered$geno7pet_sublineage_display, "<br>",
          "<strong>Frontline AMR Score:</strong> ", amr_popup_text, "<br>",
          "<strong>Source:</strong> ", df_metadata_jittered$source_display
        ),
        color = ~amr_resistance_colour(AMR_RESISTANCE_SCORE),
        radius = 5,
        fillOpacity = 0.8,
        group = "Isolates"
      )
    # adding legend for SNP distances, if we have any links.
    if (nrow(edges_filtered) > 0) {
      map <- map %>%
        addLegend(
          "bottomleft", 
          pal = pal_snp, 
          values = c(0, 20),
          title = "SNP Distance (≤ 20)", 
          opacity = 0.7
        )
    }
    # legend for the AMR resistance gradient, same pal/values pattern as the SNP legend above - amr_resistance_colour() is a true
    # colorNumeric() palette over 0-3, not a fixed set of swatches.
    map <- map %>%
      addLegend(
        "bottomright",
        pal = amr_resistance_colour,
        values = c(0, 3),
        title = paste0("Frontline AMR Score\n(", risk_source, ")"),
        opacity = 0.8,
        na.label = "No AMR data"
      )
    # adding controls to toggle layers on and off.
    map <- map %>%
      addLayersControl(
        overlayGroups = c("SNP Links", "Isolates"),
        options = layersControlOptions(collapsed = FALSE)
      ) %>%
      hideGroup("SNP Links")  
    # prep data for JavaScript.
    edges_json <- jsonlite::toJSON(data.frame(
      id = paste0("snp_link_", 1:nrow(edges_filtered)),
      snp_distance = edges_filtered$SNP_Distance,
      isolate1 = edges_filtered$Isolate1,
      isolate2 = edges_filtered$Isolate2,
      base_width = link_base_width,
      hover_width = link_hover_width,
      stringsAsFactors = FALSE
    ))
    # adding JavaScript for slider AND the cross-highlighting.
    ### JAVASCRIPT CODE HERE - NOT R ###
    map <- htmlwidgets::onRender(map, paste0('
      function(el, x) {
        var map = this;
        
        // store info about all our SNP links with connection data
        var edgesData = ', edges_json, ';
        
        // track OG styles so we can restore them
        var originalStyles = {
          links: {},
          markers: {}
        };
        
        // adding some custom CSS to position our slider at the top center
        var style = document.createElement("style");
        style.innerHTML = `
          .leaflet-top.leaflet-center {
            top: 10px;
            left: 50%;
            transform: translateX(-50%);
            position: absolute;
            pointer-events: none;
          }
          .leaflet-control-slider {
            pointer-events: auto;
          }
        `;
        document.head.appendChild(style);
        
        // create a custom spot for center-positioned controls
        map._controlCorners["center"] = L.DomUtil.create("div", "leaflet-top leaflet-center", map._controlContainer);
        
        // build our slider control
        var SliderControl = L.Control.extend({
          onAdd: function(map) {
            var container = L.DomUtil.create("div", "leaflet-control-slider");
            container.style.backgroundColor = "white";
            container.style.padding = "10px";
            container.style.borderRadius = "5px";
            container.style.boxShadow = "0 2px 4px rgba(0,0,0,0.2)";
            container.style.width = "250px";
            
            container.innerHTML = `
              <h5 style="margin-top: 0; margin-bottom: 10px; font-weight: bold;">SNP Distance Filter</h5>
              <div style="display: flex; align-items: center; gap: 10px;">
                <span style="font-size: 12px;">0</span>
                <input type="range" id="snp-distance-slider" min="0" max="20" value="20" step="1" style="flex: 1;">
                <span style="font-size: 12px;">20</span>
              </div>
              <div style="text-align: center; margin-top: 5px;">
                <span>Current threshold: <strong id="snp-distance-value">20</strong> SNPs</span>
              </div>
            `;
            
            // stop the slider from triggering map panning/zooming
            L.DomEvent.disableClickPropagation(container);
            L.DomEvent.disableScrollPropagation(container);
            
            return container;
          },
          
          onRemove: function(map) {
            // nothing to clean up
          }
        });
        
        // actually add the slider to the map
        var sliderControl = new SliderControl({ position: "center" });
        sliderControl.addTo(map);
        
        // helper function here to find a layer by its layerId
        function findLayerById(layerId) {
          var foundLayer = null;
          map.eachLayer(function(layer) {
            if (layer.options && layer.options.layerId === layerId) {
              foundLayer = layer;
            }
          });
          return foundLayer;
        }
        
        // helper function here to get original colour for a marker
        function getMarkerColor(layerId) {
          if (originalStyles.markers[layerId]) {
            return originalStyles.markers[layerId].color;
          }
          return "#036B99";  // Default fallback
        }
        
        // function to highlight an SNP link
        function highlightLink(linkLayer, isHover, edgeData) {
          if (isHover) {
            linkLayer.setStyle({
              color: "#FFFF00",  // bright yellow
              weight: edge.hover_width,  // use dynamic hover width
              opacity: 1.0
            });
          } else {
            // restore original style
            var linkId = linkLayer.options.layerId;
            if (originalStyles.links[linkId]) {
              linkLayer.setStyle(originalStyles.links[linkId]);
            }
          }
        }
        
        // function to highlight a marker
        function highlightMarker(markerLayer, highlightType) {
          if (highlightType === "primary") {
            // this is the hovered marker - making it as prominent as possible
            markerLayer.setStyle({
              radius: 10,
              fillColor: "#FFFFFF",
              color: "#FFFF00",
              weight: 3,
              fillOpacity: 1.0
            });
          } else if (highlightType === "connected") {
            // this is a connected marker - making it noticeable but less than primary
            markerLayer.setStyle({
              radius: 7,
              fillColor: markerLayer.options.color,
              color: "#FFFF00",
              weight: 2,
              fillOpacity: 1.0
            });
          } else {
            // restore OG style
            var markerId = markerLayer.options.layerId;
            if (originalStyles.markers[markerId]) {
              markerLayer.setStyle(originalStyles.markers[markerId]);
            }
          }
        }
        
        // function to show/hide links based on the slider value
        function updateSNPLinks(threshold) {
          edgesData.forEach(function(edge) {
            var layer = findLayerById(edge.id);
            
            if (layer) {
              if (edge.snp_distance <= threshold) {
                // show this link with OG style
                if (!originalStyles.links[edge.id]) {
                  originalStyles.links[edge.id] = {
                    color: layer.options.color,
                    weight: edge.base_width,  // use dynamic base width
                    opacity: 0.6
                  };
                }
                layer.setStyle(originalStyles.links[edge.id]);
              } else {
                // hide this link here
                layer.setStyle({ opacity: 0, weight: 0 });
              }
            }
          });
          
          document.getElementById("snp-distance-value").innerText = threshold;
        }
        
        // setting up hover events after map loads
        setTimeout(function() {
          // store OG marker styles
          map.eachLayer(function(layer) {
            if (layer instanceof L.CircleMarker && layer.options.layerId) {
              originalStyles.markers[layer.options.layerId] = {
                radius: layer.options.radius,
                fillColor: layer.options.color,
                color: layer.options.color,
                weight: 1,
                fillOpacity: layer.options.fillOpacity
              };
            }
          });
          
          // add hover events to SNP links
          edgesData.forEach(function(edge) {
            var linkLayer = findLayerById(edge.id);
            
            if (linkLayer) {
              // store OG link style w dynamic width
              if (!originalStyles.links[edge.id]) {
                originalStyles.links[edge.id] = {
                  color: linkLayer.options.color,
                  weight: edge.base_width,  // use dynamic base width
                  opacity: 0.6
                };
              }
              
              // hover over link
              linkLayer.on("mouseover", function(e) {
                // highlight the link itself
                highlightLink(linkLayer, true, edge);
                
                // highlight BOTH connected markers
                var marker1 = findLayerById(edge.isolate1);
                var marker2 = findLayerById(edge.isolate2);
                
                if (marker1) highlightMarker(marker1, "connected");
                if (marker2) highlightMarker(marker2, "connected");
              });
              
              // for when mouse leaves link
              linkLayer.on("mouseout", function(e) {
                // restore link
                highlightLink(linkLayer, false, edge);
                
                // restore markers
                var marker1 = findLayerById(edge.isolate1);
                var marker2 = findLayerById(edge.isolate2);
                
                if (marker1) highlightMarker(marker1, "restore");
                if (marker2) highlightMarker(marker2, "restore");
              });
            }
          });
          
          // adding hover events to isolate markers
          map.eachLayer(function(layer) {
            if (layer instanceof L.CircleMarker && layer.options.layerId) {
              var isolateId = layer.options.layerId;
              
              // hover over marker
              layer.on("mouseover", function(e) {
                // get current slider threshold
                var slider = document.getElementById("snp-distance-slider");
                var currentThreshold = slider ? parseInt(slider.value) : 20;
                
                // highlight this marker as primary
                highlightMarker(layer, "primary");
                
                // find all the connected links and markers
                edgesData.forEach(function(edge) {
                  var isConnected = false;
                  var partnerId = null;
                  
                  if (edge.isolate1 === isolateId) {
                    isConnected = true;
                    partnerId = edge.isolate2;
                  } else if (edge.isolate2 === isolateId) {
                    isConnected = true;
                    partnerId = edge.isolate1;
                  }
                  
                  if (isConnected) {
                    // only highlight if this link MEETS the current threshold
                    if (edge.snp_distance <= currentThreshold) {
                      // Highlight the link
                      var linkLayer = findLayerById(edge.id);
                      if (linkLayer) {
                        linkLayer.setStyle({
                          color: "#FFFF00",  // bright yellow
                          weight: edge.hover_width,  // use dynamic hover width
                          opacity: 1.0
                        });
                      }
                      
                      // highlight the partner marker
                      var partnerMarker = findLayerById(partnerId);
                      if (partnerMarker) {
                        highlightMarker(partnerMarker, "connected");
                      }
                    }
                  }
                });
              });
              
              // again mouse leaves marker
              layer.on("mouseout", function(e) {
                // get current slider threshold
                var slider = document.getElementById("snp-distance-slider");
                var currentThreshold = slider ? parseInt(slider.value) : 20;
                
                // restore this marker
                highlightMarker(layer, "restore");
                
                // restore all connected links and markers based on current threshold
                edgesData.forEach(function(edge) {
                  var isConnected = false;
                  var partnerId = null;
                  
                  if (edge.isolate1 === isolateId) {
                    isConnected = true;
                    partnerId = edge.isolate2;
                  } else if (edge.isolate2 === isolateId) {
                    isConnected = true;
                    partnerId = edge.isolate1;
                  }
                  
                  if (isConnected) {
                    // restore the link - but respect the slider threshold
                    var linkLayer = findLayerById(edge.id);
                    if (linkLayer) {
                      if (edge.snp_distance <= currentThreshold) {
                        // link should be visible - restore to normal visible state
                        highlightLink(linkLayer, false, edge);
                      } else {
                        // link should be hidden - restore to hidden state
                        linkLayer.setStyle({ opacity: 0, weight: 0 });
                      }
                    }
                    
                    // restore the partner marker
                    var partnerMarker = findLayerById(partnerId);
                    if (partnerMarker) highlightMarker(partnerMarker, "restore");
                  }
                });
              });
            }
          });
          
          // now set up slider functionality
          var slider = document.getElementById("snp-distance-slider");
          if (slider) {
            slider.addEventListener("input", function() {
              var threshold = parseInt(this.value);
              updateSNPLinks(threshold);
            });
            
            // start with all links visible
            updateSNPLinks(20);
          }
        }, 100);
        
        // ALSO update when the user toggles the SNP Links layer
        map.on("overlayadd", function(e) {
          if (e.name === "SNP Links") {
            var slider = document.getElementById("snp-distance-slider");
            if (slider) {
              updateSNPLinks(parseInt(slider.value));
            }
          }
        });
      }
    '))
    map
  }, error = function(e) {
    # if something goes wrong, still try to show basic map - resolve AMR resistance even in error mode.
    df_metadata <- resolve_amr_resistance(df_metadata)
    # adding jittering in error handler also.
    df_metadata_jittered <- df_metadata %>%
      group_by(latitude, longitude) %>%
      mutate(
        count_at_location = n(),
        position_in_group = row_number() - 1
      ) %>%
      ungroup() %>%
      mutate(
        latitude_adj = ifelse(count_at_location > 1,
                             latitude + runif(n(), -0.003, 0.003),
                             latitude),
        longitude_adj = ifelse(count_at_location > 1,
                              longitude + runif(n(), -0.003, 0.003),
                              longitude)
      )
    amr_source_present <- unique(na.omit(df_metadata_jittered$AMR_RESISTANCE_SOURCE))
    risk_source <- if (length(amr_source_present) == 1 && amr_source_present == "OBSERVED") {
      "based on observed (phenotype) data"
    } else if (length(amr_source_present) == 1 && amr_source_present == "PREDICTED") {
      "based on genotypic predictions"
    } else {
      "based on available AMR data"
    }
    # popup text for the Frontline AMR Score - see the main map block above for why the "Frontline AMR Score: " lead-in is stripped here.
    amr_popup_text <- ifelse(
      is.na(df_metadata_jittered$AMR_RESISTANCE_SCORE),
      "Not available (no AMR genotype data)",
      sub("^Frontline AMR Score: ", "", df_metadata_jittered$AMR_RESISTANCE_LABEL)
    )
    # PopPUNK lineage + Geno7PET sublineage, as on the main map above. lineage_calls_for_isolates function returns "Not available" rather than failing if the isolate names or the typing file arent usable here.
    fallback_names <- if ("name" %in% names(df_metadata_jittered)) {
      df_metadata_jittered$name
    } else {
      rep(NA_character_, nrow(df_metadata_jittered))
    }
    fallback_lineage_calls <- lineage_calls_for_isolates(fallback_names,
                                                         params$sample_data$value$typing)
    df_metadata_jittered$poppunk_lineage_display     <- fallback_lineage_calls$poppunk_lineage
    df_metadata_jittered$geno7pet_sublineage_display <- fallback_lineage_calls$geno7pet_sublineage
    # show a simple map WITHOUT the SNP links.
    leaflet(df_metadata_jittered) %>%
      addProviderTiles(providers$OpenStreetMap.HOT) %>%
      addCircleMarkers(
        lng = ~longitude_adj,
        lat = ~latitude_adj,
        popup = ~paste0(
          "<strong>Isolate:</strong> ", df_metadata_jittered$name, "<br>",
          if ("date" %in% names(df_metadata_jittered)) paste0("<strong>Date:</strong> ", df_metadata_jittered$date, "<br>") else "",
          "<strong>PopPUNK lineage:</strong> ", df_metadata_jittered$poppunk_lineage_display, "<br>",
          "<strong>Geno7PET sublineage:</strong> ", df_metadata_jittered$geno7pet_sublineage_display, "<br>",
          "<strong>Frontline AMR Score:</strong> ", amr_popup_text
        ),
        color = ~amr_resistance_colour(AMR_RESISTANCE_SCORE),
        radius = 5,
        fillOpacity = 0.8
      ) %>%
      addLegend(
        "bottomright",
        pal = amr_resistance_colour,
        values = c(0, 3),
        title = paste0("Frontline AMR Score\n(", risk_source, ")"),
        opacity = 0.8,
        na.label = "No AMR data"
      )
  })
} else {
  cat("Required data for map is not available (SNP matrix or geographic coordinates).")
}
```

```{r full-snp-matrix, results='asis', echo=FALSE, message=FALSE, warning=FALSE}
# SNP matrix table:
if (!is.null(params$sample_data$value$snp_matrix)) {
  snp_matrix <- params$sample_data$value$snp_matrix
  snp_matrix_dt <- DT::datatable(
    snp_matrix,
    options = list(pageLength = 10, lengthMenu = list(c(10, 25, 50, 100, -1), c('10', '25', '50', '100', 'All')), scrollX = TRUE),
    caption = 'Full SNP Matrix Table (7PET & non-7PET isolates)'
  )
  htmltools::browsable(
    htmltools::tagList(
      tags$div(class = "panel panel-default",
        tags$div(class = "panel-heading", role = "tab", id = "headingsnpmatrixmid",
          tags$h4(class = "panel-title",
            tags$a("📋 SNP Distance Matrix Table - Full Dataset (click to expand)",
                   "data-toggle" = "collapse", href = "#collapsesnpmatrixmid", `aria-expanded` = "false", `aria-controls` = "collapsesnpmatrixmid")
          )
        ),
        tags$div(id = "collapsesnpmatrixmid", class = "panel-collapse collapse", role = "tabpanel", `aria-labelledby` = "headingsnpmatrixmid",
          tags$div(class = "panel-body", snp_matrix_dt)
        )
      )
    )
  )
} else {
  cat("No SNP Matrix data available to display in table format.")
}
```

------------------------------------------------------------------------

```{r amr-resistance-stratification-criteria, results='asis', echo=FALSE, warning=FALSE, message=FALSE}
# AMR resistance description:
cat('> **What is the Frontline AMR Score?** It is an objective, 0-3 score calculated solely from Pathogenwatch\'s genomic predictions and solely from predicted resistance to these 3 GTFCC-recommended frontline antibiotics for cholera treatment. No other antibiotic tested in the uploaded Antibiotics.csv contributes to this score:\n')
cat('> \n')
cat('> • **Doxycycline (DOX)** - frontline antibiotic treatment for adults\n')
cat('> \n')
cat('> • **Azithromycin (AZM)** - preferred for children and pregnant women\n')
cat('> \n')
cat('> • **Ciprofloxacin (CIP)** - previously widely used; now monitored for rising resistance\n')
cat('> \n')
cat('> **How the score is calculated:** for each of the 3 frontline antibiotics above, an isolate scores **1 point** if predicted fully **resistant**, **0.5 points** if predicted to have **partial (intermediate)** resistance, and **0 points** if no resistance is predicted. These 3 per-antibiotic values are summed to give the final score out of 3 (e.g. resistant to 2 antibiotics plus partial resistance to the third = 1 + 1 + 0.5 = 2.5/3). Each isolate\'s score is shown on a continuous colour gradient - dark purple means a score near 0 (little to no predicted frontline resistance), yellow means a score of 3/3:\n')
cat('> \n')
cat('> **Score of 3/3** (<span style="color:#FDE725">yellow</span>): full predicted resistance to all three - DOX + AZM + CIP. Indicates the potential for complete loss of frontline GTFCC-recommended antibiotic treatments.\n')
cat('> \n')
cat('> *(A score of 2.5/3 - full predicted resistance to 2 antibiotics plus predicted partial resistance to the 3rd - falls between this band and the next.)*\n')
cat('> \n')
cat('> **Score of 2/3** (<span style="color:#35B779">green</span>): equivalent to full predicted resistance to two of the three key antibiotics (or partial resistance to two (0.5 + 0.5) along with full predicted resistance to one).\n')
cat('> \n')
cat('> *(A score of 1.5/3 - full predicted resistance to 1 antibiotic plus predicted partial resistance to a 2nd, or predicted partial resistance to all 3 - falls between this band and the next.)*\n')
cat('> \n')
cat('> **Score of 1/3** (<span style="color:#31688E">blue</span>): equivalent to full predicted resistance to one of the three (or predicted partial resistance to two). At least one effective frontline antibiotic likely remains available.\n')
cat('> \n')
cat('> *(A score of 0.5/3 - predicted partial resistance to exactly 1 antibiotic - falls between this band and the next.)*\n')
cat('> \n')
cat('> **Score of 0/3, no frontline resistance detected** (<span style="color:#440154">dark purple</span>): no predicted resistance, full or partial, to DOX, AZM, or CIP.\n')
cat('> \n')
cat('> **No AMR data available** (grey): shown when no genotype (Antibiotics.csv) data was available to calculate a score for an isolate.\n')
cat('> \n')
cat('> As a genomic report card, this score always reflects Pathogenwatch\'s predicted resistance calls only - it does not incorporate laboratory-observed (AST or MIC testing) results, even where these have been supplied in the private metadata. Any laboratory-observed phenotypic data supplied is instead compared against Pathogenwatch\'s predictions in the separate phenotype-genotype concordance section, so you can check whether your laboratory results agree with Pathogenwatch\'s genomic predictions.\n')
cat('> \n')
cat('> All isolates, regardless of score, warrant ongoing surveillance to detect the emergence of additional resistance over time. This resistance framework aligns with recommendations from the World Health Organization (WHO) and Global Task Force on Cholera Control (GTFCC) for cholera case management and antimicrobial surveillance [4][8]. In their 2022 Interim Technical Note titled "Use of antibiotics for the treatment and control of cholera", The GTFCC states that \'given that all antibiotics used against cholera have had documented resistance, the choice of empiric antibiotic should be guided by sensitivity to the local *V. cholerae* strain. When documented to be susceptible, doxycycline is the first choice of treatment for all patients: adults, including pregnant women, and children. Ciprofloxacin or azithromycin can be used as alternatives in situations where there is doxycycline resistance. Erythromycin and tetracycline are less preferred options [4].\'\n')
cat('> \n')
cat('**Partial Resistance (intermediate genotype):** Partial resistance indicates that incomplete genetic components of an antimicrobial resistance mechanism are detected in an isolate. These isolates are predicted to exhibit reduced antibiotic susceptibility but may not confer complete resistance. The phenotypic expression of partial resistance can be variable. For detailed information on detected resistance mechanisms, refer to the AMR genotype heatmap.\n')
```

**Per-isolate Frontline AMR Score breakdown**

> The table below shows, for every isolate, its predicted resistance to each of the 3 GTFCC frontline antibiotics individually, alongside the resulting combined Frontline AMR Score - so you can see exactly which antibiotic(s) are driving each isolate's score, not just the final number. Cells are coloured on the same viridis gradient used for the score throughout this report: dark purple/blue = little to no predicted frontline resistance, green = predicted partial (intermediate) resistance, yellow = full predicted resistance. Click a column header to sort.

```{r frontline-amr-breakdown-table, echo=FALSE, message=FALSE, warning=FALSE}
if (!is.null(params$sample_data$value$amr) && !is.null(df_metadata)) {
  tryCatch({
    amr_bd <- params$sample_data$value$amr
    amr_bd_name_col <- find_name_column(amr_bd)
    if (is.null(amr_bd_name_col)) {
      amr_bd_name_col <- names(amr_bd)[1]
    }
    # identify the 3 frontline antibiotic columns by flexible name matching rather than positional indexing, since Pathogenwatchs export column names and order have changed before.
    amr_bd_cols_lower <- tolower(names(amr_bd))
    find_col <- function(patterns) {
      idx <- which(amr_bd_cols_lower %in% patterns)
      if (length(idx) == 0) NULL else names(amr_bd)[idx[1]]
    }
    doxy_col <- find_col(c("doxycycline", "doxy", "dox"))
    azi_col  <- find_col(c("azithromycin", "azithro", "azm", "azi"))
    cipro_col <- find_col(c("ciprofloxacin", "cipro", "cip"))
    if (is.null(doxy_col) || is.null(azi_col) || is.null(cipro_col)) {
      stop("Could not identify all 3 frontline antibiotic columns in Antibiotics.csv")
    }
    # map each antibiotic call to its 0/0.5/1 score contribution (see amr_resistance_score() in utils.R) and a reader-facing label.
    call_to_value <- function(x) {
      case_when(
        toupper(as.character(x)) == "RESISTANT" ~ 1,
        toupper(as.character(x)) == "INTERMEDIATE" ~ 0.5,
        toupper(as.character(x)) == "NOT_FOUND" ~ 0,
        TRUE ~ NA_real_
      )
    }
    call_to_label <- function(x) {
      case_when(
        toupper(as.character(x)) == "RESISTANT" ~ "Resistant",
        toupper(as.character(x)) == "INTERMEDIATE" ~ "Partial",
        toupper(as.character(x)) == "NOT_FOUND" ~ "Not found",
        TRUE ~ "No data"
      )
    }
    breakdown_df <- data.frame(
      Isolate = amr_bd[[amr_bd_name_col]],
      Doxycycline = call_to_label(amr_bd[[doxy_col]]),
      Azithromycin = call_to_label(amr_bd[[azi_col]]),
      Ciprofloxacin = call_to_label(amr_bd[[cipro_col]]),
      stringsAsFactors = FALSE
    )
    # bring in each isolates combined Frontline AMR Score via the shared resolver, so this table cannot drift from the map or timeline.
    df_metadata_scored <- resolve_amr_resistance(df_metadata)
    meta_name_col <- find_name_column(df_metadata_scored)
    score_lookup <- df_metadata_scored %>%
      select(all_of(meta_name_col), AMR_RESISTANCE_SCORE) %>%
      rename(Isolate = !!sym(meta_name_col))
    breakdown_df <- breakdown_df %>%
      left_join(score_lookup, by = "Isolate") %>%
      rename(`Frontline AMR Score` = AMR_RESISTANCE_SCORE)
    cell_colour <- leaflet::colorNumeric("viridis", domain = c(0, 1), na.color = "#9E9E9E")
    antibiotic_bg <- DT::styleEqual(
      c("Resistant", "Partial", "Not found", "No data"),
      c(cell_colour(1), cell_colour(0.5), cell_colour(0), "#9E9E9E")
    )
    antibiotic_fg <- DT::styleEqual(
      c("Resistant", "Partial", "Not found", "No data"),
      c("black", "white", "white", "black")
    )
    score_levels <- c(0, 0.5, 1, 1.5, 2, 2.5, 3)
    score_bg <- DT::styleEqual(score_levels, amr_resistance_colour(score_levels))
    score_fg <- DT::styleEqual(score_levels, c("white", "white", "white", "white", "black", "black", "black"))
    dt <- DT::datatable(
      breakdown_df,
      options = list(pageLength = 15, scrollX = TRUE, order = list(list(4, 'desc'))),
      rownames = FALSE,
      caption = "Per-isolate predicted resistance to each of the 3 GTFCC frontline antibiotics, and the resulting Frontline AMR Score."
    ) %>%
      DT::formatStyle("Doxycycline", backgroundColor = antibiotic_bg, color = antibiotic_fg) %>%
      DT::formatStyle("Azithromycin", backgroundColor = antibiotic_bg, color = antibiotic_fg) %>%
      DT::formatStyle("Ciprofloxacin", backgroundColor = antibiotic_bg, color = antibiotic_fg) %>%
      DT::formatStyle("Frontline AMR Score", backgroundColor = score_bg, color = score_fg)
    # wrap in a collapsible panel, consistent with the other tables in this report.
    htmltools::browsable(
      htmltools::tagList(
        tags$div(class = "panel panel-default",
          tags$div(class = "panel-heading", role = "tab", id = "headingAMRBreakdown",
            tags$h4(class = "panel-title",
              tags$a("📋 Per-isolate Frontline AMR Score Breakdown Table (click to expand)",
                     "data-toggle" = "collapse", href = "#collapseAMRBreakdown", `aria-expanded` = "false", `aria-controls` = "collapseAMRBreakdown")
            )
          ),
          tags$div(id = "collapseAMRBreakdown", class = "panel-collapse collapse", role = "tabpanel", `aria-labelledby` = "headingAMRBreakdown",
            tags$div(class = "panel-body", dt)
          )
        )
      )
    )
  }, error = function(e) {
    message("Error building Frontline AMR Score breakdown table: ", e$message)
    cat("Per-isolate breakdown table unavailable - could not identify all 3 frontline antibiotic columns in the uploaded Antibiotics.csv.")
  })
} else {
  cat("No AMR genotype data available to build the per-isolate breakdown table.")
}
```

------------------------------------------------------------------------

# Assessment of Genomic Data based on GTFCC Guidance

```{r implications, results='asis', echo=FALSE, warning=FALSE, message=FALSE}
# GTFCC-focused implications generation:
# implications_box_open tracks whether the outer box has been emitted, so an error anywhere in the ~700 lines between opening and
# closing it can still be closed off by the handler below. An unclosed div swallows every section after it, not just this one.
implications_box_open <- FALSE
tryCatch({
  cat('<div class="implications-box">')
  implications_box_open <- TRUE
  cat('<h4 class="alert-heading"><em>In silico</em> Public Health Implications</h4>')
  cat('<div style="background-color: #F3E8FF; border-left: 5px solid #71319D; padding: 20px; margin: 25px 0;">')
  cat('<h5 style="color: #71319D; margin-top: 0; font-weight: bold;">GTFCC Assessment Methodology</h5>')
  cat('<p style="margin-bottom: 15px;">')
  cat('<strong>GTFCC Definition:</strong> According to the Global Task Force on Cholera Control (GTFCC), cholera is defined as a disease caused by toxigenic <em>Vibrio cholerae</em> O1 or O139, carrying the <em>ctxAB</em> genes encoding the cholera toxin (CT), linked to the seventh pandemic lineage or any lineage that might emerge with similar properties [1][2].')
  cat('</p>')
  cat('<p style="margin-bottom: 15px;">')
  cat('<strong>Two-Phase Assessment Process:</strong>')
  cat('</p>')
  cat('<p style="margin-left: 20px; margin-bottom: 10px;">')
  cat('<strong>Phase 1 - Data Quality Filtering:</strong> All submitted isolates are first evaluated using four genomic quality metrics (N50 contiguity, assembly fragmentation, genome length, GC content). Isolates with ≥ 3 suboptimal metrics are excluded from GTFCC assessment as their genomic findings may be unreliable. Only isolates passing quality thresholds proceed to Phase 2. This filtering depends on the Pathogenwatch assembly statistics file: where that file was not uploaded, genome quality cannot be assessed, no isolate is filtered out, and every submitted isolate proceeds to Phase 2 - the assessment below should be read with that in mind.')
  cat('</p>')
  cat('<p style="margin-left: 20px; margin-bottom: 15px;">')
  cat('<strong>Phase 2 - GTFCC Lineage Assessment:</strong> The GTFCC definition has two halves - a toxigenic isolate, and the 7PET lineage - and they are tested separately before being combined. The toxin test is simple: both <em>ctxA</em> and <em>ctxB</em> must be reported present. The lineage test places each quality-passing isolate in one of four categories, using its PopPUNK cluster together with three supporting 7PET markers (a complete <em>ctxAB</em> profile, an ST69/ST515 sequence type, and an O1/O139 serogroup):')
  cat('</p>')
  cat('<ul style="margin-left: 40px; margin-bottom: 15px;">')
  cat('<li style="margin-bottom: 8px;"><strong>Definitive:</strong> a clean PopPUNK cluster VC1 assignment - the canonical 7PET lineage marker.</li>')
  cat('<li style="margin-bottom: 8px;"><strong>Probable:</strong> the cluster assignment is compromised, but the supporting evidence still points to 7PET - either a merged cluster containing 1 (e.g. 1_823_923) whose confidence score reaches at least &quot;Moderate&quot;, which a complete toxin profile on its own is sufficient to achieve, or a novel cluster (e.g. VC1870) carrying all three supporting markers.</li>')
  cat('<li style="margin-bottom: 8px;"><strong>Possible:</strong> a merged cluster containing 1 whose confidence score falls below &quot;Moderate&quot;, or a novel cluster carrying two of the three supporting markers.</li>')
  cat('<li style="margin-bottom: 8px;"><strong>Non-7PET:</strong> any other cluster assignment - including a novel cluster carrying no more than one supporting marker, and an isolate with no PopPUNK cluster assignment at all.</li>')
  cat('</ul>')
  cat('<p style="margin-bottom: 0; font-style: italic;">')
  cat('An isolate is counted toward the GTFCC total <strong>only when it carries both toxin genes and its lineage category is definitive or probable</strong>. Exhaustively, that means a clean VC1 isolate with <em>ctxAB</em>; a merged-with-1 isolate with <em>ctxAB</em>; or a novel-cluster isolate carrying <em>ctxAB</em>, an ST69/ST515 sequence type and an O1/O139 serogroup together. Isolates in the possible category are not counted - the confidence attainable from a compromised cluster assignment with partial supporting evidence does not reach the level inclusion requires. Because the lineage category is decided independently of the toxin test, a definitive VC1 isolate lacking complete toxin genes is likewise not counted; it is reported as a potential isolate of concern instead. Every quality-passing isolate is then reported in the Implications of Findings section as an isolate of concern, a potential isolate of concern, an isolate of interest, or an isolate with no epidemic/pandemic potential. (Note that the Level 3 report additionally withholds the assessment entirely where the dataset&rsquo;s overall quality score falls below 1.5/3, so the two reports can differ on a low-quality dataset.)')
  cat('</p>')
  cat('</div>')
  cat('\n')
  # NARRATIVE WALKTHROUGH - Guides reader through the filtering process: get the numbers we need for the narrative here:
  if (!exists("total_samples_submitted")) total_samples_submitted <- nrow(df_metadata)
  if (!exists("samples_passing_quality")) samples_passing_quality <- character(0)
  if (!exists("n_failing_samples")) n_failing_samples <- 0
  if (!exists("isolate_count")) isolate_count <- nrow(df_metadata)
  cat('> **Assessment Process for This Dataset:**\n')
  cat('> \n')
  # STEP 1: initial sample count.
  cat('> **Step 1 - Initial Isolate Submission:** A total of ', total_samples_submitted, ' <em>Vibrio cholerae</em> isolates were submitted for genomic analysis.\n')
  cat('> \n')
  # STEP 2: quality filtering (if any samples failed).
  if (n_failing_samples > 0) {
    cat('> **Step 2 - Quality Filtering:** Of the ', total_samples_submitted, ' submitted isolates, ', n_failing_samples,
        ' ', if(n_failing_samples == 1) "isolate" else "isolates", ' (', format_pct_value((n_failing_samples/total_samples_submitted)*100),
        '%) ', if(n_failing_samples == 1) "was" else "were", ' excluded from GTFCC assessment due to having ≥ 3 suboptimal quality metrics across N50 contiguity, assembly fragmentation, genome length, and GC content. These isolates may require validation using external methods/workfows before their GTFCC status can be determined. The remaining ',
        isolate_count, ' ', if(isolate_count == 1) "isolate" else "isolates", ' (', format_pct_value((isolate_count/total_samples_submitted)*100),
        '%) met quality thresholds and proceeded to GTFCC lineage assessment (Phase 2).\n', sep='')
  } else {
    cat('> **Step 2 - Quality Filtering:** All ', total_samples_submitted, 
        ' submitted isolates met established genomic quality thresholds. All isolates proceeded to GTFCC lineage assessment.\n')
  }
  cat('> \n')
  # STEP 3: GTFCC assessment results.
  cat('> **Step 3 - GTFCC Lineage Assessment Results:** The ', isolate_count, 
      ' quality-passing isolates were evaluated against the GTFCC definition (7PET lineage + complete cholera toxin genes) using the tiered approach described above. The findings from this assessment are detailed below.\n')
  cat('> \n')
  # initialise implications list.
  implications <- list()
  implication_order <- c("gtfcc_streamlined", "gtfcc_potential_concern", "gtfcc_isolates_of_interest", "gtfcc_non_qualifying", "amr", "plasmids", "genomic_relationships")
  # get data from params, if its not already avail.
  if (!exists("df_typing") || is.null(df_typing)) {
    df_typing <- params$sample_data$value$typing %>% clean_names()
  }
  if (!exists("df_metadata") || is.null(df_metadata)) {
    df_metadata <- params$metadata %>% clean_names() %>% add_parsed_dates()
  }
  if (!exists("vir") || is.null(vir)) {
    vir <- params$sample_data$value$vir
  }
  if (!exists("snp_matrix") || is.null(snp_matrix)) {
    snp_matrix <- params$sample_data$value$snp_matrix
  }
  # GTFCC ANALYSIS:
  if (exists("enhanced_results") && !is.null(enhanced_results) && length(enhanced_results$detailed_results) > 0) {
    if (exists("samples_passing_quality") && length(samples_passing_quality) > 0) {
      # double-check: filter enhanced_results to only include samples meeting quality thresholds - this is a safety net in case enhanced_results somehow contains samples not meeting quality thresholds.
      enhanced_results$detailed_results <- enhanced_results$detailed_results[
        names(enhanced_results$detailed_results) %in% samples_passing_quality
      ]
      if (length(enhanced_results$quality_concerns) > 0) {
        enhanced_results$quality_concerns <- enhanced_results$quality_concerns[
          names(enhanced_results$quality_concerns) %in% samples_passing_quality
        ]
      }
    }
    # now count the definitive & quality-impacted cases.
    definitive_gtfcc_cases <- 0
    quality_impacted_gtfcc <- 0
    quality_impacted_details <- c()
    # names of the isolates that meet the GTFCC definition, so the Geno7PET sublineage sentence below describes exactly this set.
    gtfcc_isolate_names <- c()
    # using isolate_count for the total - this represents samples meeting quality thresholds which was set correctly in Phase 1 quality filtering.
    total_isolates_summary <- isolate_count
    for (isolate_name in names(enhanced_results$detailed_results)) {
      isolate_data <- enhanced_results$detailed_results[[isolate_name]]
      # checking if has complete toxigenic profile.
      has_complete_toxigenic <- (!is.null(isolate_data$supporting_markers) && 
                                !is.null(isolate_data$supporting_markers$has_toxigenic) && 
                                isolate_data$supporting_markers$has_toxigenic)
      if (has_complete_toxigenic) {
        if (isolate_data$category == "definitive") {
          definitive_gtfcc_cases <- definitive_gtfcc_cases + 1
          gtfcc_isolate_names <- c(gtfcc_isolate_names, isolate_name)
        } else if (isolate_data$category == "probable") {
          quality_impacted_gtfcc <- quality_impacted_gtfcc + 1
          gtfcc_isolate_names <- c(gtfcc_isolate_names, isolate_name)
          # getting quality issue detail.
          if (isolate_name %in% names(enhanced_results$quality_concerns)) {
            concern <- enhanced_results$quality_concerns[[isolate_name]]
            issue_type <- if (!is.null(concern$concern_type) && concern$concern_type == "novel") {
              "novel PopPUNK cluster"
            } else {
              "merged PopPUNK cluster"
            }
            cluster_id <- if (!is.null(concern$cluster_assignment)) concern$cluster_assignment else "unknown"
            quality_impacted_details <- c(quality_impacted_details, paste0(isolate_name, " (", issue_type, " ", cluster_id, ")"))
          }
        }
          # a "possible" isolate NEVER meets the definition - three supporting markers promote a novel cluster to probable, and two top out at a confidence score of 55 against the 60 needed for "High"....
      }
    }
    # generate streamlined assessment:
    total_confident_gtfcc <- definitive_gtfcc_cases + quality_impacted_gtfcc
    if (quality_impacted_gtfcc > 0) {
      total_confident_pct <- format_pct_value(total_confident_gtfcc/total_isolates_summary * 100)
      definitive_pct <- format_pct_value(definitive_gtfcc_cases/total_isolates_summary * 100)
      quality_impacted_pct <- format_pct_value(quality_impacted_gtfcc/total_isolates_summary * 100)
      streamlined_text <- paste0("\n> \n> **Isolates that Meet the GTFCC Definition for Cholera - Isolates of Concern:** ", total_confident_gtfcc, " of ", total_isolates_summary, 
                                " isolates (", total_confident_pct, "%) meet the GTFCC definition for cholera (7PET lineage + complete *ctxA* and *ctxB* toxigenic profile). ",
                                "This includes ", definitive_gtfcc_cases, " ", if(definitive_gtfcc_cases == 1) "isolate" else "isolates", " (", definitive_pct, "%) with  VC1 PopPUNK cluster assignment (7PET lineage) and the presence of both cholera toxin genes, ",
                                "plus ", quality_impacted_gtfcc, " additional ", if(quality_impacted_gtfcc == 1) "isolate" else "isolates", " (", quality_impacted_pct, "%) with both cholera toxin genes present but an uncertain lineage assignment (merged PopPUNK cluster assignments (e.g. 1_823_923) or novel PopPUNK cluster assignment (e.g. 1870)), however are inferred to be 7PET lineage based on the additional supporting evidence available.")
      # add specific cases with quality issues.
      if (length(quality_impacted_details) > 0) {
        if (length(quality_impacted_details) > 5) {
          # show first 5 & indicate that there are more.
          first_five <- paste(head(quality_impacted_details, 5), collapse = "; ")
          remaining_count <- length(quality_impacted_details) - 5
          streamlined_text <- paste0(streamlined_text, " Isolates with uncertain lineage assignments: ", first_five, 
                                    " and ", remaining_count, " other isolates (*see level 1 report for more details on these isolates*).")
        } else {
          # show all cases if 5 or fewer.
          streamlined_text <- paste0(streamlined_text, " Isolates with uncertain lineage assignments: ", paste(quality_impacted_details, collapse = "; "), ".")
        }
      }
      # store streamlined assessment.
      implications$gtfcc_streamlined <- streamlined_text
    } else if (definitive_gtfcc_cases > 0) {
      # all cases are definitive (clean VC1 + toxigenic) - no quality concerns.
      definitive_pct <- format_pct_value(definitive_gtfcc_cases/total_isolates_summary * 100)
      streamlined_text <- paste0("\n> \n> **Isolates that Meet the GTFCC Definition for Cholera - Isolates of Concern:** ", definitive_gtfcc_cases, " of ", total_isolates_summary,
                                " isolates (", definitive_pct, "%) meet the GTFCC definition for cholera (7PET lineage + complete *ctxA* and *ctxB* toxigenic profile). ",
                                "All ", definitive_gtfcc_cases, " isolates are determined to be PopPUNK cluster VC1 (7PET lineage) with both cholera toxin genes present.")
      # store streamlined assessment:
      implications$gtfcc_streamlined <- streamlined_text
    }
    # one sentence placing the isolates of concern within 7PET by Geno7PET sublineage, via the same summarise_geno7pet_sublineages func.
    # this is ppended only if there is something to say.
    if (!is.null(implications$gtfcc_streamlined) && length(gtfcc_isolate_names) > 0) {
      gtfcc_sublineages <- summarise_geno7pet_sublineages(df_typing, gtfcc_isolate_names)
      if (gtfcc_sublineages$n_assigned > 0) {
        gtfcc_sublineage_sentence <- paste0(
          " Within the 7PET lineage, Geno7PET sublineage typing of these isolates found that ",
          geno7pet_sublineage_list_text(gtfcc_sublineages$counts),
          if (gtfcc_sublineages$n_undetermined + gtfcc_sublineages$n_unclassifiable > 0) {
            n_unclassifiable_gtfcc <- gtfcc_sublineages$n_undetermined + gtfcc_sublineages$n_unclassifiable
            paste0(", with ", n_unclassifiable_gtfcc,
                   if (n_unclassifiable_gtfcc == 1) " isolate" else " isolates",
                   " unclassifiable at sublineage level")
          } else "",
          "."
        )
        implications$gtfcc_streamlined <- paste0(implications$gtfcc_streamlined, gtfcc_sublineage_sentence)
      }
    }
    # SAMPLES WHICH DONT MEET THE GTFCC DEFINITION:
    lineage_only_cases <- 0 # 7PET lineage but incomplete toxigenic.
    toxigenic_only_cases <- 0 # complete toxigenic but non-7PET lineage.  
    possible_7pet_cases <- 0 # possible 7PET with incomplete evidence.
    no_evidence_cases <- 0 # NO 7PET or toxigenic evidence.
    # tracking details for reporting.
    lineage_only_details <- c()
    possible_7pet_details <- c()
    for (isolate_name in names(enhanced_results$detailed_results)) {
      isolate_data <- enhanced_results$detailed_results[[isolate_name]]
      # check toxigenic & lineage status.
      has_complete_toxigenic <- (!is.null(isolate_data$supporting_markers) && 
                                !is.null(isolate_data$supporting_markers$has_toxigenic) && 
                                isolate_data$supporting_markers$has_toxigenic)
      has_7pet_evidence <- isolate_data$category %in% c("definitive", "probable", "possible")
      # skipping isolates already counted in GTFCC cases (including highly-confident novel).
      if (has_complete_toxigenic && isolate_data$category %in% c("definitive", "probable")) {
        next  # already counted as GTFCC cases.
      }
      # categorise non-qualifying cases.
      if (has_7pet_evidence && !has_complete_toxigenic) {
        # has 7PET evidence but incomplete toxigenic profile.
        lineage_only_cases <- lineage_only_cases + 1
        lineage_category <- case_when(
          isolate_data$category == "definitive" ~ "VC1",
          isolate_data$category == "probable" ~ "VC1", 
          isolate_data$category == "possible" ~ "VC1",
          TRUE ~ "VC1"
        )
        lineage_only_details <- c(lineage_only_details, paste0(isolate_name, " (", lineage_category, ")"))
      } else if (!has_7pet_evidence && has_complete_toxigenic) {
        # has complete toxigenic but no 7PET evidence.
        toxigenic_only_cases <- toxigenic_only_cases + 1
      } else if (isolate_data$category == "possible" && has_complete_toxigenic) {
        # possible 7PET with complete toxigenic - borderline case (not highly-confident).
        possible_7pet_cases <- possible_7pet_cases + 1
        if (isolate_name %in% names(enhanced_results$quality_concerns)) {
          concern <- enhanced_results$quality_concerns[[isolate_name]]
          issue_type <- if (!is.null(concern$concern_type) && concern$concern_type == "novel") {
            "novel PopPUNK cluster"
          } else {
            "merged PopPUNK cluster"
          }
          cluster_id <- if (!is.null(concern$cluster_assignment)) concern$cluster_assignment else "unknown"
          possible_7pet_details <- c(possible_7pet_details, paste0(isolate_name, " (", issue_type, " ", cluster_id, ")"))
        }
      } else if (!has_7pet_evidence && !has_complete_toxigenic) {
        # NO evidence for either criterion.
        no_evidence_cases <- no_evidence_cases + 1
      }
    }
    # POTENTIAL ISOLATES OF CONCERN: 7PET lineage but no complete cholera toxin profile. Correctly outside the GTFCC count, but given
    # their own labelled paragraph straight after the GTFCC one rather than stuck in the non-qualifying list below. Counts come from the shared utils.R helper.
    potential_concern <- summarise_potential_isolates_of_concern(
      if (exists("enhanced_results")) enhanced_results else NULL,
      if (exists("vir")) vir else NULL
    )
    if (potential_concern$n > 0) {
      # the paragraph itself is built in utils.R, so this and the Level 3 report say the same thing in their own markup (markdown here,
      # LaTeX there) from the same numbers.
      implications$gtfcc_potential_concern <-
        potential_concern_paragraph(potential_concern, total_isolates_summary)
    }
    # ISOLATES OF INTEREST: toxigenic O1/O139 isolates that are confidently not 7PET (clean non-VC1 cluster) - outside the GTFCC
    # definition on lineage rather than on toxin genes, and reported straight after it. Same shared builder the Level 3 report uses.
    isolates_of_interest <- summarise_isolates_of_interest(
      if (exists("enhanced_results")) enhanced_results else NULL,
      if (exists("df_typing")) df_typing else NULL
    )
    if (isolates_of_interest$n > 0) {
      implications$gtfcc_isolates_of_interest <-
        isolates_of_interest_paragraph(isolates_of_interest, total_isolates_summary)
    }
    # non-qualifying cases statement, built in utils.R and shared with the Level 3 report. Accounts for every quality-passing isolate
    # outside the GTFCC count, cross-referencing the ones already described above rather than restating them category by category.
    if (lineage_only_cases > 0 || toxigenic_only_cases > 0 || possible_7pet_cases > 0 || no_evidence_cases > 0) {
      implications$gtfcc_non_qualifying <- non_qualifying_paragraph(
        lineage_only         = lineage_only_cases,
        toxigenic_only       = toxigenic_only_cases,
        unassignable         = possible_7pet_cases,
        no_evidence          = no_evidence_cases,
        total_isolates       = total_isolates_summary,
        potential_concern    = if (exists("potential_concern")) potential_concern else NULL,
        isolates_of_interest = if (exists("isolates_of_interest")) isolates_of_interest else NULL,
        heading              = "Isolates that Do Not Meet the GTFCC Definition for Cholera:"
      )
    }
  } else {
    # FALLBACK when enhanced_results not avail.
    if (!is.null(vir)) {
      total_isolates_summary <- nrow(vir)
      ctx_complete_isolates <- 0
      if ("ctxA" %in% names(vir) && "ctxB" %in% names(vir)) {
        for (i in 1:nrow(vir)) {
          ctxA_status <- vir$ctxA[i]
          ctxB_status <- vir$ctxB[i]
          if (ctxA_status == "Present" && ctxB_status == "Present") {
            ctx_complete_isolates <- ctx_complete_isolates + 1
          }
        }
        if (ctx_complete_isolates > 0) {
          ctx_percentage <- format_pct_value((ctx_complete_isolates / total_isolates_summary) * 100)
          fallback_text <- paste0("**Isolates that Meet the GTFCC Definition for Cholera - Isolates of Concern:** Enhanced analysis not available. Basic assessment shows ", ctx_complete_isolates, 
                                 " of ", total_isolates_summary, " isolates (", ctx_percentage, 
                                 "%) carry complete cholera toxin genes (*ctxA* + *ctxB*). Lineage analysis required for full GTFCC assessment.")
        } else {
          fallback_text <- paste0("**Isolates that Meet the GTFCC Definition for Cholera - Isolates of Concern:** No isolates detected with complete cholera toxin genes (*ctxA* + *ctxB*).")
        }
      } else {
        fallback_text <- paste0("**Isolates that Meet the GTFCC Definition for Cholera - Isolates of Concern:** Virulence factor data not available for cholera toxin gene assessment.")
      }
      # store fallback assessment.
      implications$gtfcc_streamlined <- fallback_text
    }
  }
  # EXTRACT GTFCC-MEETING SAMPLE NAMES FOR SUBSEQUENT ANALYSES:
  gtfcc_meeting_samples <- character(0)
  # use the enhanced_results that was already calculated earlier in the report.
  if (exists("enhanced_results") && !is.null(enhanced_results) && 
      length(enhanced_results$detailed_results) > 0) {
    # extract GTFCC-meeting samples using the tiered criteria.
    for (isolate_name in names(enhanced_results$detailed_results)) {
      isolate_data <- enhanced_results$detailed_results[[isolate_name]]
      # check if this isolate has complete cholera toxin genes (ctxA + ctxB).
      has_complete_toxigenic <- (!is.null(isolate_data$supporting_markers) && 
                                !is.null(isolate_data$supporting_markers$has_toxigenic) && 
                                isolate_data$supporting_markers$has_toxigenic)
      # applying the same criteria as executive & level 3 reports.
      if (has_complete_toxigenic) {
        # include definitive cases (clean VC1 assignment).
        if (isolate_data$category == "definitive") {
          gtfcc_meeting_samples <- c(gtfcc_meeting_samples, isolate_name)
        # include probable cases (merged/novel cluster with strong supporting evidence).
        } else if (isolate_data$category == "probable") {
          gtfcc_meeting_samples <- c(gtfcc_meeting_samples, isolate_name)
        }
      }
    }
  }
  # remove dupe duplicates (just in case).
  gtfcc_meeting_samples <- unique(gtfcc_meeting_samples)
  # store the count for use in the analyses below.
  total_gtfcc_cases <- length(gtfcc_meeting_samples)
  # priority 2: AMR analysis - GTFCC samples only.
  if (length(gtfcc_meeting_samples) > 0) {
    gtfcc_count <- length(gtfcc_meeting_samples)
    # Initialise resistance counts
    doxy_resistant <- 0
    doxy_intermediate <- 0
    azithro_resistant <- 0
    azithro_intermediate <- 0
    cipro_resistant <- 0
    cipro_intermediate <- 0
    # genotype (Pathogenwatch-predicted) only, from the Antibiotics.csv data, consistent with the Frontline AMR Score used everywhere else in this report. 
    data_source <- "genotypic data"
    if (!is.null(params$sample_data$value$amr)) {
      # use the amr.csv genotype file.
      amr_data_full <- params$sample_data$value$amr
      # clean names.
      if ("janitor" %in% loadedNamespaces()) {
        amr_data_full <- amr_data_full %>% janitor::clean_names()
      } else {
        names(amr_data_full) <- tolower(gsub("[^a-zA-Z0-9]", "_", names(amr_data_full)))
      }
      # find name column.
      name_col_amr <- NULL
      possible_names <- c("name", "NAME", "genome_name", "Genome.Name", "Genome Name", "genome.name")
      for (pn in possible_names) {
        if (pn %in% names(amr_data_full)) {
          name_col_amr <- pn
          break
        }
      }
      if (!is.null(name_col_amr)) {
        # filter to GTFCC samples.
        amr_data_gtfcc <- amr_data_full %>%
          filter(.data[[name_col_amr]] %in% gtfcc_meeting_samples)
        if (nrow(amr_data_gtfcc) > 0) {
          # find antibiotic columns - be very flexible.
          find_ab_col <- function(df, patterns) {
            for (pattern in patterns) {
              matches <- grep(pattern, names(df), ignore.case = TRUE, value = TRUE)
              if (length(matches) > 0) return(matches[1])
            }
            return(NULL)
          }
          doxy_col <- find_ab_col(amr_data_gtfcc, c("doxycycline", "doxy", "dox"))
          azithro_col <- find_ab_col(amr_data_gtfcc, c("azithromycin", "azithro", "azm", "azi"))
          cipro_col <- find_ab_col(amr_data_gtfcc, c("ciprofloxacin", "cipro", "cip"))
          # count using toupper to handle some potential case variations.
          if (!is.null(doxy_col) && doxy_col %in% names(amr_data_gtfcc)) {
            doxy_resistant <- sum(toupper(as.character(amr_data_gtfcc[[doxy_col]])) == "RESISTANT", na.rm = TRUE)
            doxy_intermediate <- sum(toupper(as.character(amr_data_gtfcc[[doxy_col]])) == "INTERMEDIATE", na.rm = TRUE)
          }
          if (!is.null(azithro_col) && azithro_col %in% names(amr_data_gtfcc)) {
            azithro_resistant <- sum(toupper(as.character(amr_data_gtfcc[[azithro_col]])) == "RESISTANT", na.rm = TRUE)
            azithro_intermediate <- sum(toupper(as.character(amr_data_gtfcc[[azithro_col]])) == "INTERMEDIATE", na.rm = TRUE)
          }
          if (!is.null(cipro_col) && cipro_col %in% names(amr_data_gtfcc)) {
            cipro_resistant <- sum(toupper(as.character(amr_data_gtfcc[[cipro_col]])) == "RESISTANT", na.rm = TRUE)
            cipro_intermediate <- sum(toupper(as.character(amr_data_gtfcc[[cipro_col]])) == "INTERMEDIATE", na.rm = TRUE)
          }
        }
      }
    }
    cat(" ")
    cat(" ")
    # exact Frontline AMR Score breakdown for the summary section, via describe_amr_score_breakdown function in utils.R. 
    score_breakdown <- NULL
    no_data_count <- 0
    gtfcc_metadata <- NULL
    # resolved from the antibiotics export rather than by filtering df_metadata to the GTFCC set: gtfcc_meeting_samples is
    # derived from the typing/virulence exports, which cover every analysed isolate, while the private metadata can cover
    # fewer - so the old filter dropped any GTFCC isolate with no metadata row and reported the score distribution over a
    # smaller set than gtfcc_count, the denominator used for the percentages just below. no_data_count now counts isolates
    # that genuinely cannot be scored, so the clause it drives states a real gap. Same resolver as Level 3 and the
    # Executive Summary, so the three reports cannot disagree about the same isolates.
    frontline_gtfcc <- resolve_frontline_scores(gtfcc_meeting_samples,
                                                amr_data = params$sample_data$value$amr,
                                                metadata = df_metadata)
    score_breakdown <- describe_amr_score_breakdown(frontline_gtfcc$scores)
    no_data_count <- frontline_gtfcc$n_unscored
    # build AMR text, leading with the per-antibiotic breakdown rather than the score distribution...
    amr_text <- paste0("**Predicted Frontline AMR Scores within Isolates of Concern:** ",
                      "Of the ", gtfcc_count, " isolates meeting the GTFCC definition for cholera, predicted resistance to the 3 GTFCC-recommended frontline antibiotics for cholera treatment (doxycycline, azithromycin, and ciprofloxacin [4][8]) - using Pathogenwatch's genomic predictions - was as follows: ")
    # adding specific antibiotic resistance details (per-antibiotic).
    resistance_verb <- "have predicted"
    # doxy.
    if (doxy_resistant > 0 || doxy_intermediate > 0) {
      resist_parts <- c()
      if (doxy_resistant > 0) {
        resist_parts <- c(resist_parts, paste0(doxy_resistant, " (", format_pct_value(doxy_resistant/gtfcc_count*100), "%) ", resistance_verb, " resistance"))
      }
      if (doxy_intermediate > 0) {
        resist_parts <- c(resist_parts, paste0(doxy_intermediate, " (", format_pct_value(doxy_intermediate/gtfcc_count*100), "%) ", resistance_verb, " partial resistance"))
      }
      amr_text <- paste0(amr_text, paste(resist_parts, collapse = " and "), " to doxycycline")
    } else {
      amr_text <- paste0(amr_text, "none ", resistance_verb, " resistance to doxycycline")
    }
    # azithro.
    if (azithro_resistant > 0 || azithro_intermediate > 0) {
      resist_parts <- c()
      if (azithro_resistant > 0) {
        resist_parts <- c(resist_parts, paste0(azithro_resistant, " (", format_pct_value(azithro_resistant/gtfcc_count*100), "%) ", resistance_verb, " resistance"))
      }
      if (azithro_intermediate > 0) {
        resist_parts <- c(resist_parts, paste0(azithro_intermediate, " (", format_pct_value(azithro_intermediate/gtfcc_count*100), "%) ", resistance_verb, " partial resistance"))
      }
      amr_text <- paste0(amr_text, "; ", paste(resist_parts, collapse = " and "), " to azithromycin")
    } else {
      amr_text <- paste0(amr_text, "; none ", resistance_verb, " resistance to azithromycin")
    }
    # cipro.
    if (cipro_resistant > 0 || cipro_intermediate > 0) {
      resist_parts <- c()
      if (cipro_resistant > 0) {
        resist_parts <- c(resist_parts, paste0(cipro_resistant, " (", format_pct_value(cipro_resistant/gtfcc_count*100), "%) ", resistance_verb, " resistance"))
      }
      if (cipro_intermediate > 0) {
        resist_parts <- c(resist_parts, paste0(cipro_intermediate, " (", format_pct_value(cipro_intermediate/gtfcc_count*100), "%) ", resistance_verb, " partial resistance"))
      }
      amr_text <- paste0(amr_text, "; ", paste(resist_parts, collapse = " and "), " to ciprofloxacin")
    } else {
      amr_text <- paste0(amr_text, "; none ", resistance_verb, " resistance to ciprofloxacin")
    }
    # the resulting Frontline AMR Score distribution as plain numbers (score/3 for N isolates) rather than score_breakdown's prose column.
    score_parts <- c()
    if (!is.null(score_breakdown) && nrow(score_breakdown) > 0) {
      for (i in seq_len(nrow(score_breakdown))) {
        sb_score <- score_breakdown$score[i]
        sb_count <- score_breakdown$count[i]
        score_parts <- c(score_parts,
                        paste0(sb_score, "/3 for ", sb_count, " ", if(sb_count == 1) "isolate" else "isolates",
                              " (", format_pct_value(sb_count/gtfcc_count*100), "%)"))
      }
    }
    if (no_data_count > 0) {
      score_parts <- c(score_parts,
                      paste0(no_data_count, " ", if(no_data_count == 1) "isolate has" else "isolates have",
                            " no AMR resistance data available (",
                            format_pct_value(no_data_count/gtfcc_count*100), "%)"))
    }
    if (length(score_parts) > 0) {
      amr_text <- paste0(amr_text, ". This gives a Frontline AMR Score of ", paste(score_parts, collapse = ", "), ".")
    } else {
      amr_text <- paste0(amr_text, ".")
    }
    implications$amr <- amr_text
  } else {
    implications$amr <- "**Antimicrobial Resistance:** No isolates meet the GTFCC definition for AMR assessment."
  }
  # priority 3: plasmid Detection - GTFCC isolates only.
  if (length(gtfcc_meeting_samples) > 0 && !is.null(params$sample_data$value$df_inctyper)) {
    df_inctyper <- params$sample_data$value$df_inctyper
    if (nrow(df_inctyper) > 0) {
      tryCatch({
        df_inctyper_clean <- df_inctyper %>% clean_names()
        # filter inctyper data to GTFCC samples ONLY.
        if ("genome_name" %in% names(df_inctyper_clean)) {
          df_inctyper_gtfcc <- df_inctyper_clean %>%
            filter(genome_name %in% gtfcc_meeting_samples)
          # check for plasmid presence in GTFCC samples.
          if ("inc_match" %in% names(df_inctyper_gtfcc) && nrow(df_inctyper_gtfcc) > 0) {
            plasmid_data <- df_inctyper_gtfcc %>%
              filter(!is.na(inc_match) & inc_match != "" & inc_match != "No")
            if (nrow(plasmid_data) > 0) {
              # count isolates w/ plasmids (among GTFCC samples).
              isolates_with_plasmids <- length(unique(plasmid_data$genome_name))
              total_gtfcc_isolates <- length(gtfcc_meeting_samples)
              # count plasmid types.
              plasmid_types <- plasmid_data %>%
                count(inc_match, sort = TRUE)
              unique_plasmid_types <- nrow(plasmid_types)
              total_plasmid_detections <- nrow(plasmid_data)
              # generate plasmid summary.
              if (isolates_with_plasmids == total_gtfcc_isolates) {
                plasmid_summary <- paste0("all ", total_gtfcc_isolates, " GTFCC-meeting isolates carry plasmids")
              } else if (isolates_with_plasmids == 0) {
                plasmid_summary <- paste0("no plasmids detected in ", total_gtfcc_isolates, " GTFCC-meeting isolates")
              } else {
                plasmid_summary <- paste0(isolates_with_plasmids, " of ", total_gtfcc_isolates, " GTFCC-meeting isolates carry plasmids")
              }
              # function to expand Inc names.
              expand_inc_name <- function(inc_name) {
                if (grepl("^Inc", inc_name, ignore.case = TRUE)) {
                  inc_group <- gsub("^Inc([A-Z]+).*", "\\1", inc_name, ignore.case = TRUE)
                  return(paste0("Incompatibility type ", inc_group, " plasmid (", inc_name, ")"))
                } else {
                  return(inc_name)
                }
              }
              # apply expansion to plasmid names & create type list.
              if (unique_plasmid_types <= 3) {
                expanded_names <- sapply(plasmid_types$inc_match, function(x) {
                  safe_name <- gsub("_", "-", x, fixed = TRUE)
                  expand_inc_name(safe_name)
                })
                type_list <- paste(expanded_names, collapse = ", ")
              } else {
                first_three_expanded <- sapply(head(plasmid_types$inc_match, 3), function(x) {
                  safe_name <- gsub("_", "-", x, fixed = TRUE)
                  expand_inc_name(safe_name)
                })
                type_list <- paste0(paste(first_three_expanded, collapse = ", "), " (and ", unique_plasmid_types - 3, " other", if (unique_plasmid_types - 3 != 1) "s" else "", ")")
              }
              type_word <- ifelse(unique_plasmid_types == 1, "type", "types")
              # 3 distinct counts, each answering a different question: 
              # isolates_with_plasmids is how many isolates carry >=1 plasmid;
              # total_plasmid_detections is every isolate-plasmid hit, so it can exceed that; 
              # unique_plasmid_types is how many distinct types those detections span. Stated explicitly so detections exceeding isolates doesnt read as an error.
              implications$plasmids <- paste0("**Plasmid Detection:** Of the ", total_gtfcc_isolates,
                                            " isolates meeting the GTFCC definition for cholera, ", plasmid_summary,
                                            ". Across these ", isolates_with_plasmids, " isolate", if (isolates_with_plasmids != 1) "s" else "",
                                            ", ", total_plasmid_detections, " plasmid detection", if (total_plasmid_detections != 1) "s were" else " was",
                                            " made in total (an isolate carrying more than one plasmid type is counted once per type), representing ",
                                            unique_plasmid_types, " distinct plasmid ", type_word, ": ", type_list, ". ",
                                            "Antimicrobial resistance genes in *V. cholerae* can be located on mobile genetic elements like plasmids.")
            } else {
              # no plasmids detected in GTFCC samples.
              implications$plasmids <- paste0("**Plasmid Detection:** No plasmids detected in the ", 
                                            length(gtfcc_meeting_samples), 
                                            " isolates meeting the GTFCC definition for cholera.")
            }
          } else {
            implications$plasmids <- paste0("**Plasmid Detection:** PlasmidFinder analysis completed for GTFCC isolates but requires manual review.")
          }
        } else {
          implications$plasmids <- "**Plasmid Detection:** Unable to process PlasmidFinder data for GTFCC isolates"
        }
      }, error = function(e) {
        message("Error in plasmid analysis: ", e$message)
        implications$plasmids <- "**Plasmid Detection:** Unable to process PlasmidFinder data for plasmid analysis."
      })
    } else {
      implications$plasmids <- paste0("**Plasmid Detection:** No plasmids detected in the ", 
                                    length(gtfcc_meeting_samples), " GTFCC-meeting isolates.")
    }
  } else if (length(gtfcc_meeting_samples) > 0) {
    implications$plasmids <- paste0("**Plasmid Detection:** No plasmids detected in the ", 
                                  length(gtfcc_meeting_samples), " GTFCC-meeting isolates.")
  } else {
    implications$plasmids <- "**Plasmid Detection:** No isolates meet the GTFCC definition for plasmid assessment."
  }
  # priority 4: genomic relationships analysis - GTFCC samples only.
  if (length(gtfcc_meeting_samples) > 0 && !is.null(snp_matrix)) {
    tryCatch({
      # get the SNP matrix in proper format.
      if (is.data.frame(snp_matrix) && ncol(snp_matrix) > 1) {
        snp_row_names <- snp_matrix[[1]]
        snp_values_matrix <- as.matrix(snp_matrix[, -1])
        rownames(snp_values_matrix) <- snp_row_names
        colnames(snp_values_matrix) <- snp_row_names
      } else {
        snp_values_matrix <- snp_matrix
      }
      # filter the SNP matrix to GTFCC samples ONLY.
      gtfcc_in_snp <- intersect(rownames(snp_values_matrix), gtfcc_meeting_samples)
      if (length(gtfcc_in_snp) > 1) {
        # creating filtered SNP matrix with only GTFCC samples.
        gtfcc_snp_matrix <- snp_values_matrix[gtfcc_in_snp, gtfcc_in_snp]
        total_isolates_in_analysis <- nrow(gtfcc_snp_matrix)
        # helper function for singular / plural.
        isolate_word <- function(count) {
          if (count == 1) "isolate" else "isolates"
        }
        # finding isolates that are genetically identical / closely-related to ANY other isolate.
        identical_isolates <- c()
        closely_related_isolates <- c()
        # going through each isolate to check its relationships to all others.
        for (i in 1:nrow(gtfcc_snp_matrix)) {
          isolate_snps <- gtfcc_snp_matrix[i, ]
          # remove NA values & self-comparison.
          isolate_snps <- isolate_snps[!is.na(isolate_snps) & names(isolate_snps) != rownames(gtfcc_snp_matrix)[i]]
          # checking if this isolate is identical to any other isolate.
          if (any(isolate_snps == 0, na.rm = TRUE)) {
            identical_isolates <- c(identical_isolates, rownames(gtfcc_snp_matrix)[i])
          # if not identical, check if its closely related (1-5 SNPs) to any other isolate.
          } else if (any(isolate_snps >= 1 & isolate_snps <= 5, na.rm = TRUE)) {
            closely_related_isolates <- c(closely_related_isolates, rownames(gtfcc_snp_matrix)[i])
          }
        }
        # remove any dupes.
        identical_isolates <- unique(identical_isolates)
        closely_related_isolates <- unique(closely_related_isolates)
        # calculate overall genetic diversity stats.
        snp_values <- gtfcc_snp_matrix[upper.tri(gtfcc_snp_matrix)]
        snp_values <- snp_values[!is.na(snp_values)]
        if (length(snp_values) > 0) {
          min_snp <- min(snp_values, na.rm = TRUE)
          max_snp <- max(snp_values, na.rm = TRUE)
          median_snp <- median(snp_values, na.rm = TRUE)
          # use IQR instead of full range again.
          q25 <- quantile(snp_values, 0.25, na.rm = TRUE)
          q75 <- quantile(snp_values, 0.75, na.rm = TRUE)
          # determine genetic diversity level w/ explicit thresholds.
          diversity_level <- case_when(
            median_snp <= 2 ~ "very low (median ≤ 2 SNPs)",
            median_snp <= 5 ~ "low (median ≤ 5 SNPs)",
            median_snp <= 20 ~ "moderate (median ≤ 20 SNPs)",
            median_snp <= 50 ~ "high (median ≤ 50 SNPs)",
            TRUE ~ "very high (median > 50 SNPs)"
          )
          # count identical & closely-related.
          identical_count <- length(identical_isolates)
          closely_related_count <- length(closely_related_isolates)
          # build genomic relationships statement.
          relationship_parts <- c()
          # part 1: genetically identical isolates.
          if (identical_count > 0) {
            relationship_parts <- c(relationship_parts, paste0(identical_count, " ", isolate_word(identical_count), " are genetically identical (0 SNPs) to at least one other isolate"))
          }
          # part 2: closely related but NOT identical isolates.
          if (closely_related_count > 0) {
            relationship_parts <- c(relationship_parts, paste0(closely_related_count, " ", isolate_word(closely_related_count), " differ by 1-5 SNPs from at least one other isolate (but are not genetically identical to any isolate)"))
          }
          # build main statement now.
          if (length(relationship_parts) > 0) {
            relationship_summary <- paste0("Of the ", total_isolates_in_analysis, " isolates meeting the GTFCC definition for cholera, ", 
                                          paste(relationship_parts, collapse = "; "), ". ")
          } else {
            relationship_summary <- paste0("Of the ", total_isolates_in_analysis, " isolates meeting the GTFCC definition for cholera, no isolates show close genetic relationships (0-5 SNPs apart). ")
          }
          # adding diversity information w/ IQR.
          diversity_summary <- paste0("Overall genetic diversity is ", diversity_level, ", with typical SNP differences of ", format_snp_count(q25), "-", format_snp_count(q75), " SNPs (IQR; median: ", format_snp_count(median_snp), " SNPs). ")
          # adding public health context.
          context <- "Identical isolates and/or isolates differing by few SNPs can indicate recent transmission and/or potential common sources."
          implications$genomic_relationships <- paste0("**Genomic Relationships:** ", 
                                                       relationship_summary, 
                                                       diversity_summary, 
                                                       context)
        } else {
          implications$genomic_relationships <- paste0("**Genomic Relationships:** Unable to calculate genetic diversity for the ", 
                                                      total_isolates_in_analysis, " GTFCC-meeting isolates.")
        }
      } else if (length(gtfcc_in_snp) == 1) {
        implications$genomic_relationships <- paste0("**Genomic Relationships:** Only 1 isolate meeting the GTFCC definition is present in the SNP matrix. Pairwise comparisons require at least 2 isolates")
      } else {
        implications$genomic_relationships <- "**Genomic Relationships:** No isolates meeting the GTFCC definition are present in the SNP matrix."
      }
    }, error = function(e) {
      message("Error in genomic relationships analysis: ", e$message)
      implications$genomic_relationships <- "**Genomic Relationships:** Unable to process SNP data for genetic diversity analysis."
    })
  } else if (length(gtfcc_meeting_samples) > 0) {
    implications$genomic_relationships <- "**Genomic Relationships:** SNP matrix not available for genetic relationship analysis."
  } else {
    implications$genomic_relationships <- "**Genomic Relationships:** No isolates meet the GTFCC definition for genetic relationship analysis."
  }
  # output the implications in priority order.
  if (exists("implications") && is.list(implications) && length(implications) > 0) {
    for (key in implication_order) {
      if (key %in% names(implications) && !is.null(implications[[key]]) && nchar(trimws(implications[[key]])) > 0) {
        cat(paste0("> ", implications[[key]], "\n"))
        cat("> \n")  # add spacing between implications.
      }
    }
  } else {
    cat("> **Analysis Status:** No genomic implications could be generated from the available data.\n")
  }
  cat('</div>')
  implications_box_open <- FALSE
  # if error:
}, error = function(e) {
  # close the box we already opened before starting a fresh one, so the failure stays contained to this section instead of leaving a div open.
  if (isTRUE(implications_box_open)) cat('</div>')
  # fallback error handler that maintains the HTML structure.
  cat('<div class="implications-box">')
  cat('<h4 class="alert-heading"><em>In silico</em> Public Health Implications</h4>')
  cat('> **Analysis Status:** Unable to generate automated implications due to data processing error.\n')
  cat('> \n')
  cat('> Error details: ', e$message, '\n')
  cat('</div>')
  # debug logging - helping us to figure out what may have gone wrong.
  message("Error in implications generation: ", e$message)
})
```

------------------------------------------------------------------------

# Appendix

```{r references, results='asis', echo=FALSE, warning=FALSE, message=FALSE}
# references:
cat('<div class="references-section">')
cat('<h3>References</h3>')


references <- list(
  list(
    authors = "Global Task Force on Cholera Control (GTFCC)",
    year = "2022",
    title = "Cholera-Free Status Documentation, Recognition, Maintenance By The GTFCC",
    journal = "GTFCC Technical Guidelines",
    details = "https://www.gtfcc.org/wp-content/uploads/2022/02/7th-meeting-of-the-gtfcc-working-group-on-surveillance-2022-raoul-kamadjieu.pdf"
  ),
  list(
    authors = "Global Task Force on Cholera Control (GTFCC)",
    year = "2024",
    title = "Guidance Document: Public Health Surveillance for Cholera",
    journal = "GTFCC Technical Guidelines",
    details = "https://www.gtfcc.org/wp-content/uploads/2025/04/public-health-surveillance-for-cholera-guidance-document-2024.pdf"
  ),
  list(
    authors = "Octavia, S., Salim, A., Kurniawan, J., Lam, C., Leung, Q., et al.",
    year = "2013",
    title = "Population Structure and Evolution of Non-O1/Non-O139 *Vibrio cholerae* by Multilocus Sequence Typing",
    journal = "PLOS ONE",
    details = "8(6): e65342"
  ),
  list(
    authors = "Global Task Force on Cholera Control (GTFCC)",
    year = "2022",
    title = "Interim Technical Note - Use of antibiotics for the treatment and control of cholera",
    journal = "GTFCC Technical Guidelines",
    details = "https://www.gtfcc.org/wp-content/uploads/2025/02/gtfcc-technical-note-on-use-of-antibiotics-for-the-treatment-of-cholera.pdf"
  ),
  list(
    authors = "Mutreja, A., et al.",
    year = "2011",
    title = "Evidence for several waves of global transmission in the seventh cholera pandemic",
    journal = "Nature", 
    details = "477(7365): 462–465"
  ),
  list(
    authors = "Weill, F.-X., et al.",
    year = "2017",
    title = "Genomic history of the seventh pandemic of cholera in Africa",
    journal = "Science",
    details = "358: 785–789"
  ),
  list(
    authors = "Mutreja, A. and Dougan, G.",
    year = "2020",
    title = "Molecular epidemiology and intercontinental spread of cholera",
    journal = "Vaccine",
    details = "38: A46–A51"
  ),
  list(
    authors = "World Health Organization (WHO)",
    year = "2017",
    title = "Guidelines on cholera control",
    journal = "WHO Guidelines",
    details = "Geneva: World Health Organization"
  )
)


# output references:
for (i in 1:length(references)) {
  ref <- references[[i]]
  # Format: [1] Authors (Year). Title. *Journal*, Details.
  cat(paste0('[', i, '] ', ref$authors, ' (', ref$year, '). ', 
             ref$title, '. *', ref$journal, '*, ', ref$details, '.\n\n'))
}


cat('</div>')
cat('<div class="references-section">')
cat('<h3>Analysis Platform</h3>')
cat('> **Pathogenwatch Platform:** All genomic analyses were performed using the Pathogenwatch platform (https://pathogen.watch) (last tested on v96), a web-based tool for microbial genomic epidemiology developed by the Centre for Genomic Pathogen Surveillance.\n')
cat('> \n')
cat('> **Vibriowatch Dataset:** *Vibrio cholerae* genomic characterisation, including MLST typing, antimicrobial resistance prediction, virulence factor detection, and phylogenetic analysis, was carried out using Pathogenwatch\'s species-specific analysis tools. Isolates were placed in their genomic context using the curated Vibriowatch dataset of 6,014 *V. cholerae* genomes and their associated metadata.\n')
cat('</div>')
cat('<div class="references-section">')
cat('<h3>Report Information</h3>')
cat('> **Report Generator:** This report was generated using **VibReport**, a custom R Shiny application specifically developed for automated cholera genomic surveillance reporting.\n')
cat('> \n')
cat('> **Application Features:** VibReport integrates multiple genomic analysis output report types to provide standardised, presentation-ready reports for public health decision-making at multiple technical levels.\n')
cat('> \n')
cat('> **For Technical Details:** Complete methodological information, quality control metrics, and additional raw analysis outputs are available in the level 1 report version.\n')
cat('</div>')
cat('<div style="background-color: #fff3cd; border: 2px solid #ffc107; border-radius: 5px; padding: 15px; margin: 20px 0;">')
cat('<h4 style="color: #856404; margin-top: 0;">⚠️ Note</h4>')
cat('<p style="margin-bottom: 0;">VibReport is a research tool only - it is not a diagnostic tool.</p>')
cat('</div>')
```

------------------------------------------------------------------------
````
