## Supplementary material for "Automated genomic surveillance report cards to enable pathogen control and elimination exemplified by cholera": File S1: level_3_report.Rmd

````
---
title: "`r params$report_title`"
date: "`r format(as.Date(params$report_date), '%B %d, %Y')`"
output: 
  pdf_document:
    includes:
      in_header: "header.tex"
    latex_engine: lualatex
    keep_tex: false
    fig_width: 7
    fig_height: 4
params:
  report_title: "Cholera Genomic Analysis - Executive Summary"
  report_date: !r Sys.Date()
  metadata: NULL
  tree_data: NULL
  tree_metadata: NULL
  country_name: "Country"
  organisation_name: "Ministry of Public Health and Population"
  advisor_name: "Genomic Surveillance Team"
  add_background_section: false
  background_title: "BACKGROUND AND CONTEXT"
  background_content: ""
  add_conclusions_section: false
  conclusions_title: "INTERPRETATION AND CONCLUSIONS"
  conclusions_content: ""
  custom_header_image: NULL
  custom_header_image_name: NULL
  sample_data:
    value:
      typing: NULL
      amr: NULL
      vir: NULL
      snp_matrix: NULL
      df_stats: NULL
      df_mlst: NULL
      score_matrix: NULL
      amr_genes: NULL
      snp_data: NULL
      df_inctyper: NULL
---

```{r setup, include=FALSE}
##################################
### LEVEL 3 REPORT TEMPLATE ###
##################################
#
#
#
# knitr setup.
knitr::opts_chunk$set(
  echo = FALSE, 
  warning = FALSE, 
  message = FALSE, 
  results = 'hide',  
  fig.align = 'center',
  fig.show = 'hold'
)


# load libraries.
suppressPackageStartupMessages({
  library(dplyr)
  library(ggplot2)
  library(leaflet)
  library(knitr)
  library(maps)
  library(janitor)
  library(sf)
  library(rnaturalearth)
  library(rnaturalearthdata)
  library(cowplot)
  library(ggrepel)
  library(scatterpie)
  library(ggspatial)
  library(prettymapr)
  library(patchwork)
  library(grid)
  library(tidyverse)
  library(RColorBrewer)
  library(scales)
})


# source utils.R: knitr sets the working directory to this templates own directory, but utils.R lives one level up at the app root,
# so resolve the path properly & warn loudly if it genuinely cant be found.
utils_path <- Find(file.exists, c("utils.R",
                                  file.path("..", "utils.R"),
                                  file.path(dirname(getwd()), "utils.R")))
if (!is.null(utils_path)) {
  source(utils_path)
} else {
  warning("utils.R could not be located from ", getwd(),
          " - falling back to whatever definitions are already loaded in this R session.")
}


# ensuring utility functions are avail:
tryCatch({
  if (!exists("standardise_date_column") && !is.null(utils_path)) {
    source(utils_path)
  }
}, error = function(e) {
  warning("Could not load date processing functions from utils.R")
  # fallback function.
  standardise_date_column <- function(df) {
    if ("DATE" %in% names(df)) {
      return(df)
    } else {
      df$DATE <- NA
      return(df)
    }
  }
  create_date_summary <- function(df) {
    if ("DATE" %in% names(df) && any(!is.na(df$DATE))) {
      valid_dates <- df$DATE[!is.na(df$DATE)]
      min_date <- min(valid_dates)
      max_date <- max(valid_dates)
      if (min_date == max_date) {
        return(as.character(min_date))
      } else {
        return(paste(min_date, "-", max_date))
      }
    } else {
      return("Date range unavailable")
    }
  }
})


# globally suppress sf messages.
options(sf_use_s2 = FALSE)
sf::sf_use_s2(FALSE)


# process & clean data.
df_metadata <- params$metadata %>% 
  clean_names() %>%
  add_parsed_dates()


# extract key metrics.
isolate_count <- nrow(df_metadata)


# date range calculation.
date_range <- create_date_range_summary(df_metadata)


# geographic info - calculates the no. of unique locations from coordinates & determine country/countries.
if (all(c("latitude", "longitude") %in% names(df_metadata))) {
  # get unique coordinate pairs:
  unique_coords <- df_metadata %>%
    filter(!is.na(latitude) & !is.na(longitude)) %>%
    filter(latitude >= -90 & latitude <= 90) %>%
    filter(longitude >= -180 & longitude <= 180) %>%
    distinct(latitude, longitude)
  n_unique_locations <- nrow(unique_coords)
  unique_locations <- n_unique_locations  
  # get world countries shapefile sf.
  world <- ne_countries(scale = "medium", returnclass = "sf")
  # function to get country from coordinates.
  get_country_from_coords <- function(lat, lon) {
    tryCatch({
      point <- st_point(c(lon, lat)) %>% st_sfc(crs = 4326)
      country_index <- st_intersects(point, world, sparse = FALSE)
      if (any(country_index)) {
        return(world$name[which(country_index)[1]])
      }
      # if theres no match, well try with small buffer for near-shore points (10km)
      point_buffered <- st_buffer(point, dist = 0.1)  
      country_index_buffered <- st_intersects(point_buffered, world, sparse = FALSE)
      if (any(country_index_buffered)) {
        return(world$name[which(country_index_buffered)[1]])
      }
      return(NA)
    }, error = function(e) { return(NA) })
  }
  # get countries for all unique coordinates.
  unique_coords$country <- mapply(get_country_from_coords, 
                                  unique_coords$latitude, 
                                  unique_coords$longitude)
  # get unique countries (removes NAs).
  countries <- unique(unique_coords$country[!is.na(unique_coords$country)])
  # build countries_list variable for use in the Isolate Locations section - auto-detect country from coordinates.
  if (length(countries) == 0) {
    countries_list <- paste0(n_unique_locations, " unique ", 
                            ifelse(n_unique_locations > 1, "locations", "location"))
  } else if (length(countries) == 1) {
    countries_list <- countries[1]
  } else if (length(countries) <= 3) {
    countries_list <- paste(countries, collapse = ", ")
  } else {
    countries_list <- paste0(length(countries), " countries")
  }
  # build location text based on number of countries.
  if (length(countries) == 0) {
    location_text <- paste0(isolate_count, " isolates were isolated from ", 
                           n_unique_locations, " unique location", 
                           ifelse(n_unique_locations > 1, "s", ""), ".")
  } else if (length(countries) == 1) {
    location_text <- paste0(isolate_count, " isolates were isolated from ", 
                           n_unique_locations, " unique location", 
                           ifelse(n_unique_locations > 1, "s", ""), 
                           " in ", countries[1], ".")
  } else if (length(countries) <= 3) {
    country_list <- paste(countries, collapse = ", ")
    location_text <- paste0(isolate_count, " isolates were isolated from ", 
                           n_unique_locations, " unique locations across ", 
                           country_list, ".")  
  } else {
    location_text <- paste0(isolate_count, " isolates were isolated from ", 
                           n_unique_locations, " unique locations across ", 
                           length(countries), " countries.")
  }
} else {
  location_text <- paste0(isolate_count, " isolates were analysed (geographic coordinates not available).")
  unique_locations <- NA
  countries_list <- "location data unavailable"
}


# AMR RESISTANCE CALCULATION:
amr_data <- params$sample_data$value$amr
# fix any dupe column names in df_metadata.
if (any(duplicated(names(df_metadata)))) {
  message("WARNING: Found duplicate column names in metadata, fixing...")
  dup_cols <- which(duplicated(names(df_metadata)))
  for (i in dup_cols) {
    old_name <- names(df_metadata)[i]
    new_name <- paste0(old_name, "_", i)
    names(df_metadata)[i] <- new_name
    message("Renamed duplicate column '", old_name, "' to '", new_name, "'")
  }
}


# resolve AMR_RESISTANCE_SCORE/LABEL/SOURCE via the single shared utils.R helper.
df_metadata <- resolve_amr_resistance(df_metadata)
risk_source <- "based on genotypic predictions"
message("AMR_RESISTANCE_SCORE values: ", paste(unique(df_metadata$AMR_RESISTANCE_SCORE), collapse=", "))
message("AMR_RESISTANCE_SOURCE values: ", paste(unique(df_metadata$AMR_RESISTANCE_SOURCE), collapse=", "))


# calculate final counts for use in the report, banded by resistance score (0-3).
df_metadata$AMR_RESISTANCE_BAND <- amr_resistance_band(df_metadata$AMR_RESISTANCE_SCORE)
band_3_count <- sum(df_metadata$AMR_RESISTANCE_BAND == "3", na.rm = TRUE)
band_2_count <- sum(df_metadata$AMR_RESISTANCE_BAND == "2", na.rm = TRUE)
band_1_count <- sum(df_metadata$AMR_RESISTANCE_BAND == "1", na.rm = TRUE)
band_0_count <- sum(df_metadata$AMR_RESISTANCE_BAND == "0", na.rm = TRUE)
no_data_count <- sum(is.na(df_metadata$AMR_RESISTANCE_SCORE))
message("Final AMR counts - full resistance to all 3: ", band_3_count, ", 2 of 3: ", band_2_count, ", 1 of 3: ", band_1_count, ", none: ", band_0_count, ", no data: ", no_data_count)
message("Risk source: ", risk_source)


# initialise all variables first to prevent any errors.
has_7pet <- FALSE
lineage_info <- "Unknown lineage"
epidemic_potential <- FALSE
pet_count <- 0
pet_proportion <- 0
typing_clean <- NULL
has_ctx_genes <- FALSE
snp_values <- NULL
confidence_score <- 0
confidence_factors <- list()
assembly_quality_score <- 0
quality_issues <- character(0)
quality_warnings <- character(0)
total_samples_assessed <- 0
detailed_metrics <- list()
outlier_samples <- character(0)
failing_samples <- character(0)
samples_passing_quality <- character(0)
n_failing_samples <- 0
data_quality_acceptable <- FALSE


# NOTE: data quality assessment is performed below in the GTFCC-BASED PUBLIC HEALTH ASSESSMENT SYSTEM section - the quality score is calculated there and used to determine if the GTFCC assessment can proceed reliably.
# lineage analysis using the same approach as level 2 report:
typing_data <- params$sample_data$value$typing
vir_data <- params$sample_data$value$vir


if (!is.null(typing_data)) {
  typing_clean <- typing_data %>% clean_names()
  # use enhanced lineage assessment function (see utils.R).
  enhanced_lineage_results <- enhanced_gtfcc_lineage_assessment(typing_clean, vir_data)
  # store enhanced results locally for now but gets overwritten below with filtered-only results if there are quality failures.
  enhanced_results <- enhanced_lineage_results
  # extract counts.
  definitive_7pet <- enhanced_lineage_results$counts$definitive
  probable_7pet <- enhanced_lineage_results$counts$probable  
  possible_7pet <- enhanced_lineage_results$counts$possible
  non_7pet <- enhanced_lineage_results$counts$non_7pet
  total_isolates <- enhanced_lineage_results$counts$total
  # generate lineage_info.
  if (definitive_7pet > 0) {
    definitive_pct <- format_pct_value(definitive_7pet / total_isolates * 100)
    if (probable_7pet > 0 || possible_7pet > 0) {
      # has both definitive & quality-impacted cases.
      total_potential_7pet <- definitive_7pet + probable_7pet + possible_7pet
      total_potential_pct <- format_pct_value(total_potential_7pet / total_isolates * 100)
      lineage_info <- paste0(definitive_7pet, " of all ", total_isolates, " isolates (", definitive_pct, "%) are 7PET pandemic lineage based on PopPUNK clustering. Additionally, ", 
                             (probable_7pet + possible_7pet), " isolates (", 
                             format_pct_value((probable_7pet + possible_7pet) / total_isolates * 100), 
                             "%) MAY be 7PET (*See supplementary information for more details*). 7PET refers to the specific phylogenetic lineage of \\textit{V. cholerae} O1 El Tor that is responsible for the seventh and ongoing cholera pandemic.")
    } else {
      # only definitive 7PET cases.
      lineage_info <- paste0(definitive_7pet, " of all ", total_isolates, " isolates (", definitive_pct, "%) are 7PET pandemic lineage based on PopPUNK clustering. 7PET refers to the specific phylogenetic lineage of \\textit{V. cholerae} O1 El Tor that is responsible for the seventh and ongoing cholera pandemic.")
    }
  } else if (probable_7pet > 0 || possible_7pet > 0) {
    # no definitive, but some quality-impacted potential cases.
    potential_7pet <- probable_7pet + possible_7pet
    potential_pct <- format_pct_value(potential_7pet / total_isolates * 100)
    lineage_info <- paste0("No definitive 7PET lineage detected. However, ", potential_7pet, " isolates (", potential_pct, "%) MAY be 7PET (*See supplementary information for more details*). 7PET refers to the specific phylogenetic lineage of \\textit{V. cholerae} O1 El Tor that is responsible for the seventh and ongoing cholera pandemic.")
  } else {
    # no 7PET evidence - show dominant non-7PET lineage.
    if ("vc" %in% names(typing_clean)) {
      vc_counts <- table(typing_clean$vc)
      vc_counts_sorted <- sort(vc_counts, decreasing = TRUE)
      if (length(vc_counts_sorted) == 1) {
        dominant_vc <- names(vc_counts_sorted)[1]
        lineage_info <- paste0("All isolates are VC", dominant_vc, " lineage (non-7PET)")
      } else {
        # shows top 2 lineages.
        top_2 <- head(vc_counts_sorted, 2)
        lineage_parts <- sapply(names(top_2), function(vc) {
          count <- top_2[vc]
          pct <- format_pct_value(count / total_isolates * 100)
          paste0("VC", vc, " (", count, " isolates, ", pct, "%)")
        })
        lineage_info <- paste0("No evidence of 7PET pandemic lineage. 7PET refers to the specific phylogenetic lineage of \\textit{V. cholerae} O1 El Tor that is responsible for the seventh and ongoing cholera pandemic. Dominant lineages: ", paste(lineage_parts, collapse = ", "))
      }
    } else {
      lineage_info <- "No evidence of 7PET pandemic lineage detected. 7PET refers to the specific phylogenetic lineage of \\textit{V. cholerae} O1 El Tor that is responsible for the seventh and ongoing cholera pandemic."
    }
  }
  # Geno7PET sublineage clause: appended to whichever lineage_info branch above was taken - PopPUNK says whether an isolate is 7PET, Geno7PET says where 
  # within it. Kept to 1 clause: the three commonest sublineages are named and any remainder collapsed. Silent when the typing export has no sublineage column, or when nothing in the dataset was assigned one.
  sublineage_summary_l3 <- summarise_geno7pet_sublineages(typing_clean)
  if (sublineage_summary_l3$n_assigned > 0) {
    lineage_info <- paste0(
      lineage_info,
      " Within 7PET, Geno7PET sublineage typing found that ",
      geno7pet_sublineage_list_text(sublineage_summary_l3$counts, max_items = 3), "."
    )
  }
  # store enhanced results for confidence assessment (if needed elsewhere).
  enhanced_lineage_data <- enhanced_lineage_results
  # maintain existing has_7pet variable for other code that depends on it.
  has_7pet <- (definitive_7pet > 0) || (probable_7pet > 0) || (possible_7pet > 0)
  # serogroup info.
  serogroup_cols <- grep("serogroup", names(typing_clean), ignore.case = TRUE, value = TRUE)
  if (length(serogroup_cols) > 0) {
    serogroup_col <- serogroup_cols[1]
    serogroups <- unique(typing_clean[[serogroup_col]][!is.na(typing_clean[[serogroup_col]])])
    epidemic_potential <- any(serogroups %in% c("O1", "O139"))
  }
}


# virulence assessment (vir_data was already loaded above during lineage analysis).
if (!is.null(vir_data)) {
  if ("ctxA" %in% names(vir_data) && "ctxB" %in% names(vir_data)) {
    ctx_present <- sum(vir_data$ctxA == "Present" & vir_data$ctxB == "Present", na.rm = TRUE)
    has_ctx_genes <- ctx_present > (nrow(vir_data) * 0.5)
  }
}


# plasmid assessment.
plasmid_detected <- FALSE
plasmid_prevalence <- 0
plasmid_summary <- "No plasmid data available"
plasmid_risk_level <- "UNKNOWN"
high_risk_plasmids <- character(0)
inctyper_data <- params$sample_data$value$df_inctyper


if (!is.null(inctyper_data) && nrow(inctyper_data) > 0) {
  tryCatch({
    # clean column names.
    inctyper_clean <- inctyper_data %>% 
      janitor::clean_names()
    # check for different possible column structures.
    if ("inc_match" %in% names(inctyper_clean) && "genome_name" %in% names(inctyper_clean)) {
      # standard IncTyper format.
      plasmid_data <- inctyper_clean %>%
        filter(!is.na(inc_match) & inc_match != "" & inc_match != "No")
      if (nrow(plasmid_data) > 0) {
        plasmid_detected <- TRUE
        # count isolates with plasmids.
        isolates_with_plasmids <- length(unique(plasmid_data$genome_name))
        plasmid_prevalence <- isolates_with_plasmids / isolate_count
        # get plasmid type counts.
        plasmid_types <- plasmid_data %>%
          count(inc_match, sort = TRUE)
        # identify plasmid types of concern.
        high_risk_patterns <- c("IncA/C", "IncA", "IncC", "IncX3", "IncP1", "IncN", "IncW")
        high_risk_plasmids <- plasmid_types %>%
          filter(inc_match %in% high_risk_patterns | 
                 grepl("IncA|IncC", inc_match, ignore.case = TRUE)) %>%
          pull(inc_match)
        # stratify risk level based on how common/concerning the detected plasmid types are.
        if (length(high_risk_plasmids) > 0 && plasmid_prevalence >= 0.3) {
          plasmid_risk_level <- "HIGH"
        } else if (length(high_risk_plasmids) > 0 || plasmid_prevalence >= 0.5) {
          plasmid_risk_level <- "MODERATE"
        } else if (plasmid_prevalence >= 0.1) {
          plasmid_risk_level <- "LOW"
        } else {
          plasmid_risk_level <- "MINIMAL"
        }
        # create executive summary.
        if (nrow(plasmid_types) == 1) {
          plasmid_summary <- paste0(plasmid_types$inc_match[1], " detected in ", 
                                   isolates_with_plasmids, " isolates (", 
                                   format_pct_value(plasmid_prevalence * 100), "%).")
        } else {
          top_plasmids <- head(plasmid_types, 3)
          plasmid_list <- paste(top_plasmids$inc_match, collapse = ", ")
          remaining <- nrow(plasmid_types) - 3
          if (remaining > 0) {
            plasmid_summary <- paste0(plasmid_list, " and ", remaining, " other types in ", 
                                     isolates_with_plasmids, " isolates (", 
                                     format_pct_value(plasmid_prevalence * 100), "%).")
          } else {
            plasmid_summary <- paste0(plasmid_list, " detected in ", 
                                     isolates_with_plasmids, " isolates (", 
                                     format_pct_value(plasmid_prevalence * 100), "%).")
          }
        }
      } else {
        plasmid_summary <- "No plasmids detected"
        plasmid_risk_level <- "NONE"
      }
    } else {
      # alternative column structure - try group or match_id.
      alt_col <- if ("group" %in% names(inctyper_clean)) "group" else if ("match_id" %in% names(inctyper_clean)) "match_id" else NULL
      if (!is.null(alt_col)) {
        plasmid_data_alt <- inctyper_clean %>%
          filter(!is.na(.data[[alt_col]]) & .data[[alt_col]] != "" & .data[[alt_col]] != "No")
        if (nrow(plasmid_data_alt) > 0) {
          plasmid_detected <- TRUE
          unique_isolates <- length(unique(inctyper_clean[[if("genome_name" %in% names(inctyper_clean)) "genome_name" else names(inctyper_clean)[1]]]))
          plasmid_prevalence <- unique_isolates / isolate_count
          plasmid_summary <- paste0("Plasmids detected in ", unique_isolates, " isolates (", 
                                   format_pct_value(plasmid_prevalence * 100), "%) - manual review required")
          plasmid_risk_level <- "UNKNOWN"
        } else {
          plasmid_summary <- "No plasmids detected"
          plasmid_risk_level <- "NONE"
        }
      } else {
        plasmid_summary <- "Plasmid data format not recognised"
        plasmid_risk_level <- "UNKNOWN"
      }
    }
  }, error = function(e) {
    message("Error in plasmid analysis: ", e$message)
    plasmid_summary <- "Error processing plasmid data"
    plasmid_risk_level <- "UNKNOWN"
  })
} else {
  plasmid_summary <- "No plasmids detected"
  plasmid_risk_level <- "NONE"
}


# GTFCC-BASED PUBLIC HEALTH ASSESSMENT SYSTEM - initialise variables:
failing_samples <- character(0)
samples_passing_quality <- character(0)
n_failing_samples <- 0
assembly_quality_score <- 0
total_samples_assessed <- 0
detailed_metrics <- list()
outlier_samples <- character(0)
data_quality_acceptable <- FALSE

total_confident_gtfcc <- 0
definitive_gtfcc_cases <- 0
quality_impacted_gtfcc <- 0


# store total samples submitted (before any exclusions).
total_samples_submitted <- isolate_count 


# define quality thresholds.
thresholds <- list(
  n50 = list(excellent = 250000, good = 150000),
  contigs = list(excellent = 700, good = 800),
  length = list(min_good = 3300000, max_good = 5300000, min_acceptable = 3100000, max_acceptable = 5500000),
  gc = list(min_good = 41.3, max_good = 48.6, min_acceptable = 40, max_acceptable = 50)
)


if (!is.null(params$sample_data$value$df_stats)) {
  df_stats <- params$sample_data$value$df_stats
  total_samples_submitted <- nrow(df_stats)
  sample_name_col <- NULL
  possible_name_cols <- c("NAME", "name", "Name", "Sample", "sample", "ID", "id", "Genome.Name", "genome_name")
  for (col in possible_name_cols) {
    if (col %in% names(df_stats)) {
      sample_name_col <- col
      break
    }
  }
  if (is.null(sample_name_col)) {
    df_stats$Sample_ID <- paste0("Sample_", 1:nrow(df_stats))
    sample_name_col <- "Sample_ID"
  }
  # find genome length column.
  genome_length_col <- if("GENOME LENGTH" %in% names(df_stats)) {
    "GENOME LENGTH"
  } else if("genome_length" %in% names(df_stats)) {
    "genome_length"
  } else {
    NULL
  }
  # PHASE 1: IDENTIFY FAILING SAMPLES (>=3 suboptimal metrics) - these samples will be excluded from GTFCC assessment.
  for (i in 1:nrow(df_stats)) {
    suboptimal_count <- 0
    # check N50.
    if (!is.na(df_stats$N50[i]) && df_stats$N50[i] < thresholds$n50$good) {
      suboptimal_count <- suboptimal_count + 1
    }
    # check contigs.
    if ("NO. CONTIGS" %in% names(df_stats)) {
      if (!is.na(df_stats$`NO. CONTIGS`[i]) && df_stats$`NO. CONTIGS`[i] > thresholds$contigs$good) {
        suboptimal_count <- suboptimal_count + 1
      }
    }
    # check genome length.
    if (!is.null(genome_length_col) && !is.na(df_stats[[genome_length_col]][i])) {
      length_val <- df_stats[[genome_length_col]][i]
      if (length_val < thresholds$length$min_acceptable || length_val > thresholds$length$max_acceptable) {
        suboptimal_count <- suboptimal_count + 1
      }
    }
    # check GC content.
    if ("% GC CONTENT" %in% names(df_stats)) {
      if (!is.na(df_stats$`% GC CONTENT`[i])) {
        gc_val <- df_stats$`% GC CONTENT`[i]
        if (gc_val < thresholds$gc$min_acceptable || gc_val > thresholds$gc$max_acceptable) {
          suboptimal_count <- suboptimal_count + 1
        }
      }
    }
    # categorise sample based on suboptimal count.
    if (suboptimal_count >= 3) {
      failing_samples <- c(failing_samples, df_stats[[sample_name_col]][i])
    } else {
      samples_passing_quality <- c(samples_passing_quality, df_stats[[sample_name_col]][i])
    }
  }
  n_failing_samples <- length(failing_samples)
  n_passing_samples <- total_samples_submitted - n_failing_samples
  # update isolate_count to reflect only qualitypassing samples.
  isolate_count <- n_passing_samples
  # also store as outlier_samples for backwards compatibility with existing report sections.
  outlier_samples <- failing_samples
  # PHASE 2: CALCULATE QUALITY SCORE ON PASSING SAMPLES ONLY.
  if (length(samples_passing_quality) > 0) {
    df_stats_filtered <- df_stats %>% filter(.data[[sample_name_col]] %in% samples_passing_quality)
    total_samples_assessed <- nrow(df_stats_filtered)
    if (total_samples_assessed > 0) {
      # N50 assessment.
      excellent_n50 <- sum(df_stats_filtered$N50 >= thresholds$n50$excellent, na.rm = TRUE)
      good_n50 <- sum(df_stats_filtered$N50 >= thresholds$n50$good & 
                      df_stats_filtered$N50 < thresholds$n50$excellent, na.rm = TRUE)
      poor_n50 <- sum(df_stats_filtered$N50 < thresholds$n50$good, na.rm = TRUE)
      n50_score <- (excellent_n50 * 1.0 + good_n50 * 0.5 + poor_n50 * 0.0) / total_samples_assessed
      detailed_metrics$n50 <- list(
        excellent = excellent_n50,
        good = good_n50,
        poor = poor_n50
      )
      # contig count assessment.
      excellent_contigs <- sum(df_stats_filtered$`NO. CONTIGS` <= thresholds$contigs$excellent, na.rm = TRUE)
      good_contigs <- sum(df_stats_filtered$`NO. CONTIGS` > thresholds$contigs$excellent & 
                          df_stats_filtered$`NO. CONTIGS` <= thresholds$contigs$good, na.rm = TRUE)
      poor_contigs <- sum(df_stats_filtered$`NO. CONTIGS` > thresholds$contigs$good, na.rm = TRUE)
      contigs_score <- (excellent_contigs * 1.0 + good_contigs * 0.5 + poor_contigs * 0.0) / total_samples_assessed
      detailed_metrics$contigs <- list(
        excellent = excellent_contigs,
        good = good_contigs,
        poor = poor_contigs
      )
      # genome length assessment.
      if (!is.null(genome_length_col)) {
        valid_lengths <- df_stats_filtered[[genome_length_col]][!is.na(df_stats_filtered[[genome_length_col]])]
        good_length <- sum(valid_lengths >= thresholds$length$min_good & 
                           valid_lengths <= thresholds$length$max_good, na.rm = TRUE)
        acceptable_length <- sum((valid_lengths >= thresholds$length$min_acceptable & 
                                 valid_lengths < thresholds$length$min_good) |
                                (valid_lengths > thresholds$length$max_good & 
                                 valid_lengths <= thresholds$length$max_acceptable), na.rm = TRUE)
        poor_length <- sum(valid_lengths < thresholds$length$min_acceptable | 
                           valid_lengths > thresholds$length$max_acceptable, na.rm = TRUE)
        length_score <- if(length(valid_lengths) > 0) {
          (good_length * 1.0 + acceptable_length * 0.5 + poor_length * 0.0) / length(valid_lengths)
        } else { 0.5 }
      } else {
        good_length <- 0
        acceptable_length <- 0
        poor_length <- 0
        length_score <- 0.5
      }
      detailed_metrics$length <- list(
        excellent = good_length,
        acceptable = acceptable_length,
        poor = poor_length
      )
      # GC content assessment.
      good_gc <- sum(df_stats_filtered$`% GC CONTENT` >= thresholds$gc$min_good & 
                     df_stats_filtered$`% GC CONTENT` <= thresholds$gc$max_good, na.rm = TRUE)
      acceptable_gc <- sum((df_stats_filtered$`% GC CONTENT` >= thresholds$gc$min_acceptable & 
                           df_stats_filtered$`% GC CONTENT` < thresholds$gc$min_good) |
                          (df_stats_filtered$`% GC CONTENT` > thresholds$gc$max_good & 
                           df_stats_filtered$`% GC CONTENT` <= thresholds$gc$max_acceptable), na.rm = TRUE)
      poor_gc <- sum(df_stats_filtered$`% GC CONTENT` < thresholds$gc$min_acceptable | 
                     df_stats_filtered$`% GC CONTENT` > thresholds$gc$max_acceptable, na.rm = TRUE)
      gc_score <- (good_gc * 1.0 + acceptable_gc * 0.5 + poor_gc * 0.0) / total_samples_assessed
      detailed_metrics$gc <- list(
        excellent = good_gc,
        acceptable = acceptable_gc,
        poor = poor_gc
      )
      # calculate overall assembly quality score (0-3 scale).
      assembly_quality_score <- round((n50_score + contigs_score + length_score + gc_score) / 4 * 3, 2)
    }
  }
} else {
  # no quality data available.
  total_samples_assessed <- 0
  assembly_quality_score <- 0
  total_samples_submitted <- isolate_count
}


# QUALITY CHECK DECISION.
QUALITY_THRESHOLD <- 1.5
quality_data_available <- total_samples_assessed > 0
data_quality_acceptable <- if (quality_data_available) {
  assembly_quality_score >= QUALITY_THRESHOLD
} else {
  FALSE
}


# generate quality text function.
generate_quality_text <- function() {
  if (total_samples_assessed == 0) {
    return("Assembly statistics not available for quality assessment.")
  }
  if (assembly_quality_score >= 2.0) {
    base_text <- paste0("Data quality thresholds have been met (score: ", assembly_quality_score, "/3).")
  } else if (assembly_quality_score >= 1.5) {
    base_text <- paste0("Data quality thresholds have been met (score: ", assembly_quality_score, "/3), however genomic findings should be interpreted with caution.")
  } else {
    base_text <- paste0("Data quality thresholds have **not** been met (score: ", assembly_quality_score, "/3), genomic findings may be unreliable.")
  }
  return(base_text)
}


# 7PET SNP DISTANCE QUALITY CHECK.
snp_quality_warning_high_level <- FALSE
high_snp_pairs_high_level <- 0
total_7pet_pairs_high_level <- 0
total_7pet_for_snp_high_level <- 0
pct_high_snp_high_level <- 0


if (!is.null(params$sample_data$value$snp_matrix) && !is.null(params$sample_data$value$typing)) {
  tryCatch({
    snp_matrix_check <- params$sample_data$value$snp_matrix
    df_typing_check <- params$sample_data$value$typing %>% clean_names()
    # find VC column to identify suspected 7PET isolates.
    vc_col_name_check <- NULL
    possible_vc_names_check <- c("vc", "VC", "Vc", "vC", "poppunk_cluster", "PopPUNK Cluster")
    for (col_name in possible_vc_names_check) {
      if (col_name %in% names(df_typing_check)) {
        vc_col_name_check <- col_name
        break
      }
    }
    if (!is.null(vc_col_name_check)) {
      # identify suspected 7PET isolates - cluster "1", "VC1", or merged clusters starting with "1_".
      pet_isolates_check <- df_typing_check %>%
        filter(!is.na(.data[[vc_col_name_check]])) %>%
        filter(
          .data[[vc_col_name_check]] == "1" | 
          .data[[vc_col_name_check]] == "VC1" |
          grepl("^1_", as.character(.data[[vc_col_name_check]]))
        )
      total_7pet_for_snp_high_level <- nrow(pet_isolates_check)
      # need at least 2 isolates for pairwise comparisons.
      if (total_7pet_for_snp_high_level > 1) {
        name_col_check <- NULL
        possible_name_cols_check <- c("name", "NAME", "genome_name", "Genome Name", "genome.name", "isolate", "id")
        for (col in possible_name_cols_check) {
          if (col %in% names(pet_isolates_check)) {
            name_col_check <- col
            break
          }
        }
        if (!is.null(name_col_check) && is.data.frame(snp_matrix_check) && ncol(snp_matrix_check) > 1) {
          pet_names_check <- pet_isolates_check[[name_col_check]]
          isolate_col_check <- names(snp_matrix_check)[1]
        # filter SNP matrix to 7PET isolates only.
          pet_snp_matrix_check2 <- snp_matrix_check %>%
            filter(.data[[isolate_col_check]] %in% pet_names_check) %>%
            select(all_of(isolate_col_check), any_of(pet_names_check))
          if (nrow(pet_snp_matrix_check2) > 1 && ncol(pet_snp_matrix_check2) > 1) {
            # count pairwise comparisons with SNP distance greater or equal than 104.
            snp_values_check2 <- as.matrix(pet_snp_matrix_check2[, -1])
            # count pairs with high SNP distances (divide by 2 for symmetric matrix).
            high_snp_pairs_high_level <- sum(snp_values_check2 >= 104, na.rm = TRUE) / 2
            # calculate total possible pairwise comparisons.
            n_isolates_check <- nrow(pet_snp_matrix_check2)
            total_7pet_pairs_high_level <- (n_isolates_check * (n_isolates_check - 1)) / 2
            if (total_7pet_pairs_high_level > 0 && high_snp_pairs_high_level > 0) {
              snp_quality_warning_high_level <- TRUE
              pct_high_snp_high_level <- format_pct_value((high_snp_pairs_high_level / total_7pet_pairs_high_level) * 100)
            }
          }
        }
      }
    }
  }, error = function(e) {
    message("Error in 7PET SNP distance check for level 3 report: ", e$message)
  })
}


# PHASE 2: GTFCC-BASED PUBLIC HEALTH ASSESSMENT: we must rerun enhanced_gtfcc_lineage_assessment on ONLY the quality-passing samples - the enhanced_results created earlier uses ALL samples before quality filtering - we need the filtered versions here.
if (data_quality_acceptable) {
  typing_data <- params$sample_data$value$typing
  vir_data <- params$sample_data$value$vir
  if (!is.null(typing_data)) {
    typing_clean <- typing_data %>% clean_names()
  } else {
    typing_clean <- NULL
  }
  # FILTER DATA TO QUALITY-PASSING SAMPLES ONLY.
  typing_filtered <- typing_clean
  vir_filtered <- vir_data
  if (length(samples_passing_quality) > 0 && n_failing_samples > 0) {
    typing_name_col <- NULL
    possible_names <- c("name", "NAME", "Name", "genome_name", "Genome.Name", 
                        "Genome Name", "sample", "Sample", "id", "ID")
    for (col in possible_names) {
      if (col %in% names(typing_clean)) {
        typing_name_col <- col
        break
      }
    }
    if (!is.null(typing_name_col)) {
      typing_filtered <- typing_clean %>% 
        filter(.data[[typing_name_col]] %in% samples_passing_quality)
    }
    if (!is.null(vir_data)) {
      vir_name_col <- NULL
      for (col in possible_names) {
        if (col %in% names(vir_data)) {
          vir_name_col <- col
          break
        }
      }
      if (!is.null(vir_name_col)) {
        vir_filtered <- vir_data %>% 
          filter(.data[[vir_name_col]] %in% samples_passing_quality)
      }
    }
  }
  # re-run enhanced GTFCC lineage assessment on FILTERED data only.
  if (exists("enhanced_gtfcc_lineage_assessment")) {
    enhanced_results_filtered <- enhanced_gtfcc_lineage_assessment(typing_filtered, vir_filtered)
    # use the filtered results for GTFCC assessment.
    enhanced_results <- enhanced_results_filtered
  }
  # GTFCC ASSESSMENT LOGIC: initialise counters.
  definitive_gtfcc_cases <- 0      # clean VC1 assignment + ctxAB present.
  quality_impacted_gtfcc <- 0       # probable 7PET + ctxAB (confident but may have quality issues impacting lineage assignment).
  lineage_only_cases <- 0           # 7PET lineage but incomplete toxigenic profile.
  toxigenic_only_cases <- 0          # complete toxigenic but non-7PET lineage.
  possible_7pet_cases <- 0          # possible 7PET w/ incomplete evidence.
  no_evidence_cases <- 0            # no 7PET or toxigenic evidence.
  total_isolates_summary <- 0
  quality_impacted_details <- c()
  lineage_only_details <- c()
  possible_7pet_details <- c()
  # method 1: use the enhanced_results if its avail (preferred way).
  if (exists("enhanced_results") && !is.null(enhanced_results) && length(enhanced_results$detailed_results) > 0) {
    total_isolates_summary <- length(enhanced_results$detailed_results)
    for (isolate_name in names(enhanced_results$detailed_results)) {
      isolate_data <- enhanced_results$detailed_results[[isolate_name]]
      # check if has complete toxigenic profile (ctxA + ctxB).
      has_complete_toxigenic <- (!is.null(isolate_data$supporting_markers) && 
                                !is.null(isolate_data$supporting_markers$has_toxigenic) && 
                                isolate_data$supporting_markers$has_toxigenic)
      has_7pet_evidence <- isolate_data$category %in% c("definitive", "probable", "possible")
      if (has_complete_toxigenic) {
        if (isolate_data$category == "definitive") {
          # clean VC1 + ctxAB = definitive GTFCC.
          definitive_gtfcc_cases <- definitive_gtfcc_cases + 1
        } else if (isolate_data$category == "probable") {
          # quality-impacted but confident 7PET + ctxAB = additional GTFCC.
          quality_impacted_gtfcc <- quality_impacted_gtfcc + 1
          # get details about the quality issue.
          if (isolate_name %in% names(enhanced_results$quality_concerns)) {
            concern <- enhanced_results$quality_concerns[[isolate_name]]
            issue_type <- if (!is.null(concern$concern_type) && concern$concern_type == "novel") {
              "novel PopPUNK cluster"
            } else {
              "merged PopPUNK cluster"
            }
            cluster_id <- if (!is.null(concern$cluster_assignment)) concern$cluster_assignment else "unknown"
            quality_impacted_details <- c(quality_impacted_details, paste0(isolate_name, " (", issue_type, " ", cluster_id, ")"))
          }
        } else if (isolate_data$category == "possible") {
          possible_7pet_cases <- possible_7pet_cases + 1
          if (isolate_name %in% names(enhanced_results$quality_concerns)) {
            concern <- enhanced_results$quality_concerns[[isolate_name]]
            issue_type <- if (!is.null(concern$concern_type) && concern$concern_type == "novel") {
              "novel PopPUNK cluster"
            } else {
              "merged PopPUNK cluster"
            }
            cluster_id <- if (!is.null(concern$cluster_assignment)) concern$cluster_assignment else "unknown"
            possible_7pet_details <- c(possible_7pet_details, paste0(isolate_name, " (", issue_type, " ", cluster_id, ")"))
          }
        }
      } else {
        # no complete toxigenic profile.
        if (has_7pet_evidence && !has_complete_toxigenic) {
          # has 7PET evidence but incomplete toxigenic profile.
          lineage_only_cases <- lineage_only_cases + 1
          lineage_category <- case_when(
            isolate_data$category == "definitive" ~ "VC1",
            isolate_data$category == "probable" ~ "probable 7PET", 
            isolate_data$category == "possible" ~ "unresolved lineage",
            TRUE ~ "7PET evidence"
          )
          lineage_only_details <- c(lineage_only_details, paste0(isolate_name, " (", lineage_category, ")"))
        } else if (!has_7pet_evidence && has_complete_toxigenic) {
          # has complete toxigenic but no 7PET evidence.
          toxigenic_only_cases <- toxigenic_only_cases + 1
        } else if (!has_7pet_evidence && !has_complete_toxigenic) {
          # no evidence for either criterion.
          no_evidence_cases <- no_evidence_cases + 1
        }
      }
    }
  } else {
     # method 2: fallback calculation (basic GTFCC assessment): uses the FILTERED data (typing_filtered and vir_filtered) set up above.
     # priority 1: toxigenic status (ctxAB genes).
    ctx_complete_isolates <- 0
    if (!is.null(vir_filtered)) {
      total_isolates_summary <- nrow(vir_filtered)
      if ("ctxA" %in% names(vir_filtered) && "ctxB" %in% names(vir_filtered)) {
        for (i in 1:nrow(vir_filtered)) {
          ctxA_status <- vir_filtered$ctxA[i]
          ctxB_status <- vir_filtered$ctxB[i]
          # complete: both present.
          if (ctxA_status == "Present" && ctxB_status == "Present") {
            ctx_complete_isolates <- ctx_complete_isolates + 1
          }
        }
      }
    }
    # priority 2: lineage status (7PET).
    vc1_isolates <- 0
    if (!is.null(typing_filtered)) {
      # find VC column.
      vc_col_name <- NULL
      possible_vc_names <- c("vc", "VC", "Vc", "vC")
      for (col_name in possible_vc_names) {
        if (col_name %in% names(typing_filtered)) {
          vc_col_name <- col_name
          break
        }
      }
      if (!is.null(vc_col_name)) {
        vc1_isolates <- sum(typing_filtered[[vc_col_name]] == 1, na.rm = TRUE)
      }
    }
    # calculate isolates meeting BOTH criteria by checking each isolate individually.
    both_criteria_isolates <- 0
    if (!is.null(vir_filtered) && !is.null(typing_filtered) && !is.null(vc_col_name)) {
      vir_names <- if("NAME" %in% names(vir_filtered)) vir_filtered$NAME else if("name" %in% names(vir_filtered)) vir_filtered$name else rownames(vir_filtered)
      typing_names <- if("name" %in% names(typing_filtered)) typing_filtered$name else if("NAME" %in% names(typing_filtered)) typing_filtered$NAME else rownames(typing_filtered)
      # creating a mapping for 7PET status.
      lineage_status <- setNames(typing_filtered[[vc_col_name]], typing_names)
      # checking each isolate for both complete toxigenic profile AND 7PET lineage.
      for (i in 1:nrow(vir_filtered)) {
        isolate_name <- vir_names[i]
        ctxA_status <- if("ctxA" %in% names(vir_filtered)) vir_filtered$ctxA[i] else "Not found"
        ctxB_status <- if("ctxB" %in% names(vir_filtered)) vir_filtered$ctxB[i] else "Not found"
        # check if this isolate has complete toxigenic profile.
        has_complete_toxigenic <- (ctxA_status == "Present" && ctxB_status == "Present")
        # check if this isolate has 7PET lineage.
        has_7pet_lineage <- if(isolate_name %in% names(lineage_status)) {
          lineage_status[isolate_name] == 1
        } else {
          FALSE
        }
        # count if both criteria are met.
        if (has_complete_toxigenic && has_7pet_lineage) {
          both_criteria_isolates <- both_criteria_isolates + 1
        }
      }
    }
    # for fallback, all qualifying cases are considered "definitive".
    definitive_gtfcc_cases <- both_criteria_isolates
    quality_impacted_gtfcc <- 0
    lineage_only_cases <- max(0, vc1_isolates - both_criteria_isolates)
    toxigenic_only_cases <- max(0, ctx_complete_isolates - both_criteria_isolates)
    no_evidence_cases <- max(0, total_isolates_summary - both_criteria_isolates - lineage_only_cases - toxigenic_only_cases)
  }
  # PHASE 3: PUBLIC HEALTH ASSESSMENT (NOW CODED LATER ON INSTEAD OF HERE)
  total_confident_gtfcc <- definitive_gtfcc_cases + quality_impacted_gtfcc
  # POTENTIAL isolates of concern: 7PET lineage but without a complete cholera toxin profile. Same isolates as lineage_only_cases above, via the shared utils.R helper so this banner, the Level 2 implications text and the Executive Summary give one number.
  potential_concern <- summarise_potential_isolates_of_concern(
    if (exists("enhanced_results")) enhanced_results else NULL,
    if (exists("vir_filtered")) vir_filtered else NULL
  )
  # ISOLATES OF INTEREST: toxigenic O1/O139 isolates that are confidently not 7PET - outside the GTFCC definition on lineage.
  isolates_of_interest <- summarise_isolates_of_interest(
    if (exists("enhanced_results")) enhanced_results else NULL,
    if (exists("typing_filtered")) typing_filtered else NULL
  )
  # RESIDUAL ISOLATES: everything the three flags did not take, counted from the assessment results against the flagged isolate names so the number cannot drift out of step with the flags.
  gtfcc_counted_names <- character(0)
  if (exists("enhanced_results") && !is.null(enhanced_results$detailed_results)) {
    gtfcc_counted_names <- Filter(function(nm) {
      .counts_toward_gtfcc(nm, enhanced_results$detailed_results[[nm]], enhanced_results$quality_concerns)
    }, names(enhanced_results$detailed_results))
  }
  residual_isolates <- summarise_residual_isolates(
    if (exists("enhanced_results")) enhanced_results else NULL,
    c(gtfcc_counted_names, potential_concern$isolates, isolates_of_interest$isolates)
  )
}


# GENERATE FINAL OUTPUT BOX - updated to match executive report approach w/ combined messaging:
confidence_assessment_output <- function() {
  # calculate GTFCC percentage (based on quality-passing samples only).
  gtfcc_pct <- if(isolate_count > 0) format_pct_value((total_confident_gtfcc / isolate_count) * 100) else 0
  # whether any of the other three banners will appear below this one - needed by both the title and the body, so resolved once here.
  other_flags_present <- (exists("potential_concern") && potential_concern$n > 0) ||
    (exists("isolates_of_interest") && isolates_of_interest$n > 0)
  # whether the leading box is worth showing at all. If nothing meets the GTFCC definition but the other banners do have isolates to report, a green all-clear on top of them puts the reassurance before the findings. The scope line under the heading carries it instead.
  show_leading_box <- !(data_quality_acceptable && total_confident_gtfcc == 0 && other_flags_present)
  if (show_leading_box) {
  # header & colours from the assessment results. Every title names what the box is about - the isolate class, or what happened to the assessment - so each banner is self-describing.
  if (data_quality_acceptable) {
    if (total_confident_gtfcc > 0) {
      # isolates of concern detected - RED header.
      header_title <- paste0(toupper(if(total_confident_gtfcc == 1) "ISOLATE" else "ISOLATES"), " OF PUBLIC HEALTH CONCERN")
      box_color <- "red!10"
      frame_color <- "red!50!black"
    } else {
      # no isolates meet the GTFCC definition - GREEN header. Where other banners do appear below, "no isolates of public health concern" would contradict them, so the title narrows to what is actually true: none met the GTFCC definition.
      header_title <- if (other_flags_present) {
        "NO ISOLATES MEET THE GTFCC DEFINITION"
      } else {
        "NO ISOLATES OF PUBLIC HEALTH CONCERN"
      }
      box_color <- "green!10"
      frame_color <- "green!50!black"
    }
  } else if (!quality_data_available) {
    # nothing was measured - ORANGE header naming the missing input rather than implying poor data.
    header_title <- "ASSESSMENT NOT PERFORMED - GENOME ASSEMBLY STATISTICS NOT SUPPLIED"
    box_color <- "orange!10"
    frame_color <- "orange!50!black"
  } else {
    # data quality issues - ORANGE header.
    header_title <- "ASSESSMENT INCONCLUSIVE - DATA QUALITY CONCERNS"
    box_color <- "orange!10"
    frame_color <- "orange!50!black"
  }
  # create the box w/ appropriate header and colours.
  cat("\\begin{tcolorbox}[colback=", box_color, ",colframe=", frame_color, ",title=", header_title, "]\n", sep="")
  # generate the content based on assessment results.
  if (data_quality_acceptable) {  
    if (total_confident_gtfcc > 0) {
      # found isolates that meet GTFCC definition.
      concern_word <- if(total_confident_gtfcc == 1) "Isolate" else "Isolates"
      meets_word <- if(total_confident_gtfcc == 1) "meets" else "meet"
      cat("\\textbf{", concern_word, " of concern detected - ", total_confident_gtfcc, " of ", 
          isolate_count, " ", if(isolate_count == 1) "isolate" else "isolates", 
          " meeting quality thresholds (", gtfcc_pct, "\\%) ", meets_word, 
          " the GTFCC definition for cholera}", sep="")
      if (n_failing_samples > 0) {
        cat("\n\n")
        cat("\\textit{Results inconclusive for ", n_failing_samples, " ",
            if(n_failing_samples == 1) "isolate" else "isolates",
            " due to data quality concerns}", sep="")
      }
    } else {
      # no isolates meet the GTFCC definition. Only claim "no epidemic/pandemic potential" when nothing at all was flagged - with other boxes shown immediately below, that claim would contradict them on the same page.
      if (other_flags_present) {
        cat("\\textbf{No isolates meet the GTFCC definition for cholera - none of the ",
            isolate_count, " ", if(isolate_count == 1) "isolate" else "isolates",
            " meeting quality thresholds ", if(isolate_count == 1) "satisfies" else "satisfy",
            " both criteria (7PET lineage + complete cholera toxin genes)}", sep="")
      } else {
        cat("\\textbf{No isolates of epidemic/pandemic potential detected - ",
            isolate_count, " ", if(isolate_count == 1) "isolate" else "isolates",
            " meeting quality thresholds do not meet the GTFCC definition for cholera}", sep="")
      }
      # add note about excluded samples if any.
      if (n_failing_samples > 0) {
        cat("\n\n")
        cat("\\textit{Results inconclusive for ", n_failing_samples, " ",
            if(n_failing_samples == 1) "isolate" else "isolates",
            " due to data quality concerns}", sep="")
      }
    }
  } else if (!quality_data_available) {
    # nothing was measured, so nothing failed - say so rather than reporting a 0/3 quality score.
    cat("\\textbf{GTFCC assessment not performed - genome assembly statistics were not supplied, ",
        "so genome quality could not be assessed}", sep="")
    cat("\n\n")
    cat("\\textit{Upload the Pathogenwatch assembly statistics file to enable the GTFCC assessment. ",
        "No conclusion about the GTFCC status of these isolates should be drawn from this report.}", sep="")
  } else {
    # data quality concerns prevent definitive assessment for ALL samples.
    cat("\\textbf{Results inconclusive due to data quality concerns (score: ",
        assembly_quality_score, "/3.0, threshold $\\geq$ 1.5)}", sep="")
  }
  cat("\n")
  cat("\\end{tcolorbox}")
  cat("\n\n")
  }
  # SECOND BANNER: 7PET isolates without a complete cholera toxin profile. Outside the GTFCC count, but being 7PET they warrant follow-up rather than disappearing into the non-qualifying list further down. Shown only when data quality is good enough for the assessment above to mean anything.
  if (data_quality_acceptable && exists("potential_concern") && potential_concern$n > 0) {
    # include_ctx_detail = FALSE: the per-gene toxin profile is given in the Implications of Findings section below, so the banner states the finding and leaves the detail to the section that exists for it.
    cat(potential_concern_banner_latex(potential_concern, isolate_count, include_ctx_detail = FALSE))
  }
  # THIRD BANNER: toxigenic O1/O139 isolates that are confidently not 7PET. Last in the red -> orange -> yellow sequence the banners form, and gated on data quality for the same reason as the orange one above.
  if (data_quality_acceptable && exists("isolates_of_interest") && isolates_of_interest$n > 0) {
    cat(isolates_of_interest_banner_latex(isolates_of_interest, isolate_count))
  }
  # FOURTH BANNER: everything left over, so the four banners together account for every quality-passing isolate. Suppressed when nothing else was flagged, since there is then no remainder and the all-clear banner at the top already says this.
  if (data_quality_acceptable && exists("residual_isolates") && residual_isolates$n > 0) {
    something_else_flagged <- total_confident_gtfcc > 0 ||
      (exists("potential_concern") && potential_concern$n > 0) ||
      (exists("isolates_of_interest") && isolates_of_interest$n > 0)
    cat(residual_isolates_banner_latex(residual_isolates, isolate_count, something_else_flagged))
  }
}


# METHODOLOGY DOCUMENTATION:
methodology_output <- function() {
  cat("\\textbf{\\textit{In Silico} Public Health Assessment Methodology:} This assessment determines whether a public health concern notification is triggered at the top of this report. The assessment uses a two-phase approach:\n")
  cat('\n')
  cat("\\vspace{0.5em}")
  cat('\n')
  cat("**Phase 1 - Data Quality Assessment:** Data quality is evaluated using the scoring system described above (N50 contiguity, assembly fragmentation, genome length, GC content) using guideline data thresholds specific to *V. cholerae*. Isolates with $\\geq$ 3 suboptimal metrics across these quality thresholds are excluded from GTFCC assessment. The public health concern notification is ONLY triggered if the remaining isolates in the dataset that individually pass the quality check collectively achieve an overall quality score $\\geq$ 1.5/3. This cutoff logic aims to ensure that notifications are based on reliable genomic data.\n")
  cat('\n')
  cat("\\vspace{0.5em}")
  cat('\n')
  cat("**Phase 2 - GTFCC Definition Evaluation:** For datasets passing the overall data quality threshold ($\\geq$ 1.5/3), only isolates meeting quality thresholds (those without $\\geq$ 3 suboptimal metrics) are evaluated against the Global Task Force on Cholera Control (GTFCC) definition for cholera, which requires:\n")
  cat('\n')
  cat("\\vspace{0.3em}")
  cat('\n')
  cat("(1) 7PET pandemic lineage (identified via PopPUNK cluster VC1);\n") 
  cat('\n')
  cat("\\vspace{0.3em}")
  cat('\n')
  cat("(2) Complete cholera toxin genes (*ctxA* and *ctxB*).\n") 
  cat('\n')
  cat("\\vspace{0.5em}")
  cat('\n')
  cat("**Lineage Assignment Approach:** PopPUNK clustering is the primary method for 7PET lineage identification. When PopPUNK produces uncertain results (e.g. merged PopPUNK clusters (e.g. 1_823_923) or novel PopPUNK clusters (e.g. 1870)), the same three supporting 7PET markers described below are evaluated: a complete cholera toxin (*ctxAB*) profile, an ST69/ST515 sequence type assignment and an O1/O139 serogroup prediction. Isolates with uncertain lineage assignments but strong supporting evidence and complete cholera toxin genes may still be classified as meeting the GTFCC definition.\n")
  cat('\n')
  cat("\\vspace{0.5em}")
  cat('\n')
  cat("**Sublineage Assignment Approach:** Where PopPUNK places an isolate in the 7PET lineage, Geno7PET is used to place it within that lineage. Since the 1960s, 7PET has split into many sublineages (e.g. AFR10/T10, AFR15/T15, BD-2), and Geno7PET is an *in silico* genotyping method that assigns 7PET genomes to those sublineages using signature SNPs characteristic of each one, reporting a hierarchical class such as 3.1.4 (which corresponds to the previously named sublineage AFR10/T10). Because a 7PET sublineage is only meaningful for a genome that is itself 7PET, the class is reported only for isolates assigned to PopPUNK cluster VC1. Isolates in a non-VC1 cluster are reported as 'Not 7PET', while isolates with an uncertain PopPUNK assignment (a merged cluster containing VC1, or a novel cluster), or for which Geno7PET cannot determine the sublineage, are reported as 'unclassifiable' rather than 'Not 7PET'. Full per-class detail, including the correspondence between Geno7PET classes and sublineages already named in the literature, is given in the Level 1 and Level 2 reports.\n")
  cat('\n')
  cat("\\vspace{0.5em}")
  cat('\n')
  cat("**GTFCC Inclusion Criteria:** The GTFCC definition has two halves - a toxigenic isolate, and the 7PET lineage - and this report tests them separately before combining them. The toxin (*ctxAB*) test is straightforward: both *ctxA* and *ctxB* must be reported present. The lineage test places each isolate in one of four categories, using its PopPUNK cluster together with three supporting 7PET markers (a complete *ctxAB* profile, an ST69/ST515 sequence type, and an O1/O139 serogroup). **Definitive** - a clean PopPUNK cluster VC1 assignment, i.e. VC1 on its own rather than within a merged cluster - the canonical 7PET marker. **Probable** - the cluster assignment is uncertain, but the supporting evidence still points to 7PET: a merged cluster containing 1 (e.g. 1\\_823\\_923) whose confidence score reaches at least 'Moderate', which a complete toxin profile on its own is sufficient to achieve, or a novel cluster (e.g. currently VC1870 in Pathogenwatch) carrying all three supporting markers. **Possible** - a merged cluster containing 1 whose confidence score falls below 'Moderate', or a novel cluster carrying two of the three supporting markers. **Non-7PET** - any other cluster assignment, including a novel cluster carrying no more than one supporting marker, and an isolate with no PopPUNK cluster assignment at all. An isolate is counted toward the GTFCC total ONLY when it carries both toxin genes AND its lineage category is definitive or probable. Exhaustively, that means a clean VC1 isolate with *ctxAB*; a merged-with-1 isolate with *ctxAB*; or a novel-cluster isolate carrying *ctxAB*, an ST69/ST515 sequence type and an O1/O139 serogroup together. Isolates in the possible category are not counted - the confidence attainable from an uncertain cluster assignment with partial supporting evidence does not reach the level inclusion requires. Because the lineage category is decided independently of the toxin test, a definitive VC1 isolate lacking complete toxin genes is likewise not counted; it is reported as a potential isolate of concern instead.\n")
  cat('\n')
  cat("\\vspace{0.5em}")
  cat('\n')
  cat("**How every isolate is accounted for:** Up to four banners at the head of the Public Health Assessment Summary section apportion every quality-passing isolate in descending order of public health priority - isolates of public health concern (red: meet the GTFCC definition); potential isolates of concern (orange: one criterion could not be confirmed, either 7PET lineage with an incomplete toxin profile, or a complete toxin profile and a 7PET-associated sequence type with an unresolved lineage assignment); isolates of interest (yellow: toxigenic and of an epidemic serogroup, but not assigned to 7PET); and isolates with no epidemic/pandemic potential (green: the remainder). Each banner appears only where the dataset contains isolates of that kind, and each group is described in full in the Implications of Findings section.\n")
  cat('\n')
  cat("\\vspace{0.5em}")
  cat('\n')
  cat("**Public Health Concern Notification:** The leading banner is the notification, and which one leads depends on the data quality assessment. If the overall data quality score is below 1.5/3, the GTFCC assessment is not performed at all and a single banner reports the result as inconclusive. The same applies where assembly statistics were not supplied, in which case the banner says so explicitly - genome quality could not be assessed, and no conclusion about the GTFCC status of any isolate should be drawn from the report. Where the score meets the threshold, the assessment runs on the quality-passing isolates and the leading banner is red if at least one isolate meets the GTFCC definition, or green if none does.\n")
  cat('\n')
  cat("\\vspace{0.5em}")
  cat('\n')
  cat("**Note:** GTFCC-based genomic findings (lineage, toxin genes, serogroup, etc.) reported in the 'Implications of Findings' section are based on quality-passing isolates only. Isolates excluded at the quality-filtering stage are listed in the Data Quality Assessment section and require further analysis before their GTFCC status can be determined.\n")
  cat('\n')
  cat("\\vspace{0.5em}")
  cat('\n')
}

```

\begin{textblock*}{4cm}(1cm,1cm)
\end{textblock*}

```{r custom-header-image, echo=FALSE, results='asis', fig.align='center'}
# display custom header image if such info is provided by user.
if (!is.null(params$custom_header_image) && params$custom_header_image != "") {
  # use the absolute path provided from app.R.
  if (file.exists(params$custom_header_image)) {
    cat("\\vspace{-0.3cm}\n")  
    cat("\\begin{figure}[H]\n")
    cat("\\centering\n")
    # use the absolute path for includegraphics + we also need to escape backslashes for Windows paths.
    image_path_latex <- gsub("\\\\", "/", params$custom_header_image)
    cat(paste0("\\includegraphics[width=0.8\\textwidth,height=4cm,keepaspectratio]{", 
               image_path_latex, "}\n"))
    cat("\\end{figure}\n")
    cat("\\vspace{0.3cm}\n")  
    # debugging.
    message("Image included in PDF from: ", image_path_latex)
  } else {
    # fallback: try use just the filename if absolute path fails.
    if (!is.null(params$custom_header_image_name)) {
      cat("\\vspace{-0.3cm}\n")
      cat("\\begin{figure}[H]\n")
      cat("\\centering\n")
      cat(paste0("\\includegraphics[width=0.8\\textwidth,height=4cm,keepaspectratio]{", 
                 params$custom_header_image_name, "}\n"))
      cat("\\end{figure}\n")
      cat("\\vspace{0.3cm}\n")
      message("Image included using filename: ", params$custom_header_image_name)
    } else {
      message("Custom header image not found at: ", params$custom_header_image)
    }
  }
}
```

\begin{center}

{\LARGE\bfseries `r params$report_title`}

\vspace{0.3cm}

\textbf{\Large `r params$organisation_name`}

\vspace{0.1cm}

\textbf{\Large `r params$country_name`}

\vspace{0.3cm}

{\large `r format(as.Date(params$report_date), '%B %d, %Y')`}

\vspace{0.3cm}

\textit{Isolate Collection Period: `r date_range`}

\textit{Analysis carried out by: `r params$advisor_name`}

\end{center}

\vspace{0.3cm}

\section{PUBLIC HEALTH ASSESSMENT SUMMARY}

```{r assessment-scope, results='asis'}
# scope line:
if (!quality_data_available) {
  cat("\\textit{Genome quality could not be assessed - assembly statistics were not supplied, so no public health assessment was performed.}")
} else if (!data_quality_acceptable) {
  # the dataset-level score gate is separate from the per-isolate filter: isolates can clear Phase 1 while the overall score still falls short, and "assessed on all N isolates" would then describe an assessment that was never carried out.
  cat("\\textit{The public health assessment was not completed - the overall data quality score (",
      assembly_quality_score, "/3) did not meet the 1.5 threshold.}", sep = "")
} else if (n_failing_samples > 0) {
  cat("\\textit{Assessed on the ", isolate_count, " ",
      if (isolate_count == 1) "isolate" else "isolates",
      " that met genomic quality thresholds. ", n_failing_samples, " ",
      if (n_failing_samples == 1) "isolate was" else "isolates were",
      " excluded at quality filtering and ", if (n_failing_samples == 1) "is" else "are",
      " listed in the Data Quality Assessment section.}", sep = "")
} else {
  cat("\\textit{Assessed on all ", isolate_count, " ",
      if (isolate_count == 1) "isolate" else "isolates",
      ", each of which met genomic quality thresholds.}", sep = "")
}
# where nothing meets the GTFCC definition but other banners DO appear, the leading green box is suppressed, so state that fact here instead - it is a positive finding and should not disappear.
if (quality_data_available && data_quality_acceptable && total_confident_gtfcc == 0 &&
    ((exists("potential_concern") && potential_concern$n > 0) ||
     (exists("isolates_of_interest") && isolates_of_interest$n > 0))) {
  cat(" \\textit{No isolates met the GTFCC definition for cholera.}")
}
cat("\n\n")
```

\vspace{0.2cm}

```{r confidence-assessment, results='asis'}
confidence_assessment_output()
```

\vspace{0.3cm}

\section{SUMMARY OF KEY GENOMIC FINDINGS}

```{r findings-scope, results='asis'}
# scope line again - see assessment-scope chunk above...
cat("\\textit{Based on all ", total_samples_submitted, " submitted ",
    if (total_samples_submitted == 1) "isolate" else "isolates",
    ", including any excluded from the assessment above on quality grounds.}", sep = "")
cat("\n\n")
```

\vspace{0.2cm}

```{r key-findings, results='asis'}
# analysis methodology.
cat("\\textbf{Analysis Methodology:} Bioinformatics analysis of the genomes of ", 
    total_samples_submitted, " \\textit{Vibrio cholerae} ", 
    if(total_samples_submitted == 1) "isolate" else "isolates", 
    " on the Pathogenwatch (last tested on v96) platform, in the context of the curated Vibriowatch dataset [1][2].", sep="")
cat("\n\n")

# isolate locations - using country detection like executive report - first part: describes total samples and locations.
cat("\\textbf{Isolate Locations:} ", total_samples_submitted, " ",
    if(total_samples_submitted == 1) "isolate was" else "isolates were",
    " isolated from ", unique_locations, " unique ",
    if(unique_locations == 1) "location" else "locations", 
    " across ", countries_list, " from ", date_range, ".", sep="")
cat(" See the map below for the geographic distribution.")
cat(missing_metadata_sentence(df_metadata, has_timeline = FALSE))
cat("\n\n")

# overall data quality - consolidated statement covering exclusions and quality score.
cat("\\textbf{Overall Data Quality:} ")
if (n_failing_samples > 0) {
  # some samples were excluded - combined statement to avoid repetition.
  cat(n_failing_samples, " of ", total_samples_submitted, " ",
      if(total_samples_submitted == 1) "isolate" else "isolates",
      " did not meet genomic data quality thresholds ($\\geq$ 3 suboptimal metrics) and ",
      if(n_failing_samples == 1) "has" else "have",
      " been excluded from GTFCC assessment but included in other analyses where appropriate - see supplementary information for list of excluded isolates and quality score calculations. ", sep="")
  cat("Overall quality score for the remaining ", isolate_count, " ",
      if(isolate_count == 1) "isolate that meets quality thresholds" else "isolates that meet quality thresholds", ": ",
      assembly_quality_score, "/3.", sep="")
} else {
  # all samples passed quality - combine into single concise statement.
  if (assembly_quality_score >= 2.0) {
    cat("All ", total_samples_submitted, " ",
        if(total_samples_submitted == 1) "isolate" else "isolates",
        " met genomic data quality thresholds (overall quality score: ",
        assembly_quality_score, "/3).", sep="")
  } else if (assembly_quality_score >= 1.5) {
    cat("All ", total_samples_submitted, " ",
        if(total_samples_submitted == 1) "isolate" else "isolates",
        " met genomic data quality thresholds (overall quality score: ",
        assembly_quality_score, "/3), however genomic findings should be interpreted with caution.", sep="")
  } else {
    # this shouldnt happen (all passed but score <1.5) but handle it just in case.
    cat("All ", total_samples_submitted, " ",
        if(total_samples_submitted == 1) "isolate" else "isolates",
        " assessed. Overall quality score: ",
        assembly_quality_score, "/3. Genomic findings may be unreliable.", sep="")
  }
}
cat("\n\n")

# add sequencing quality concern if 7PET SNP distances are suspiciously high.
if (snp_quality_warning_high_level && total_7pet_for_snp_high_level > 1) {
  cat("\\textbf{Sequencing Quality Concern:} ")
  cat("The genetic data shows large differences between isolates that are expected to be similar. ")
  cat("Pandemic cholera isolates (7PET lineage) are typically closely related to each other, commonly differing by 0-20 SNPs, but ", 
      pct_high_snp_high_level, "\\% of comparisons between suspected pandemic cholera isolates in this dataset (either PopPUNK cluster '1', or merged PopPUNK cluster containing '1_') show greater variation than expected ($\\geq$ 104 SNPs). ", sep="")
  cat("This may reflect presence of historical 7PET isolates or potential errors introduced during sequencing processes rather than true biological differences. ")
  cat("The genetic relationship findings in this report should be interpreted with caution.\n\n")
}
```

\textbf{Lineage:} `r lineage_info`

\textbf{Key Virulence Profile:}
```{r virulence-profile, results='asis'}
if (!is.null(vir_data)) {
  total_isolates <- nrow(vir_data)
  # initialise counters for cholera toxin (CT) gene analysis.
  ctx_complete_isolates <- 0
  ctx_partial_isolates <- 0 
  ctx_absent_isolates <- 0
  ctx_both_incomplete <- 0
  ctx_mixed_partial <- 0
  # check CT genes on a perisolate basis.
  if ("ctxA" %in% names(vir_data) && "ctxB" %in% names(vir_data)) {
    # classified through the same .ctx_gene_state() helper the potential-isolates-of-concern section uses, so the 2 sections
    # can never disagree about the same isolate. an incomplete gene alongside an undetected one is an incomplete profile, not
    # an absence - only an isolate w/ neither gene detected at all counts as absent, which is what the sentence below claims.
    # going through the helper also picks up the INCOMPLETE/PARTIAL/TRUNCATED wording & casing variants newer Pathogenwatch
    # exports write, & is NA-safe, which the old per-row string equality was not.
    ctxA_state <- .ctx_gene_state(vir_data$ctxA)
    ctxB_state <- .ctx_gene_state(vir_data$ctxB)
    ctx_complete_isolates <- sum(ctxA_state == "full" & ctxB_state == "full")
    ctx_absent_isolates   <- sum(ctxA_state == "absent" & ctxB_state == "absent")
    ctx_partial_isolates  <- total_isolates - ctx_complete_isolates - ctx_absent_isolates
    # subtypes of partial, for the wording of the sentence below.
    ctx_both_incomplete   <- sum(ctxA_state == "partial" & ctxB_state == "partial")
    ctx_mixed_partial     <- ctx_partial_isolates - ctx_both_incomplete
    # calculate percentages.
    ctx_complete_pct <- format_pct_value(ctx_complete_isolates/total_isolates*100)
    ctx_partial_pct <- format_pct_value(ctx_partial_isolates/total_isolates*100)
    ctx_absent_pct <- format_pct_value(ctx_absent_isolates/total_isolates*100)
    # generate summary based on findings with descriptions.
    ctx_summary <- c()
    if (ctx_complete_isolates > 0) {
      if (ctx_complete_isolates == total_isolates) {
        ctx_summary <- c(ctx_summary, paste0("Complete set of genes encoding cholera toxin (*ctxA* + *ctxB*) detected in all ", total_isolates, " isolates."))
      } else {
        ctx_summary <- c(ctx_summary, paste0("Complete set of genes encoding cholera toxin (*ctxA* + *ctxB*) detected in ", ctx_complete_isolates, " of all ", total_isolates, " isolates (", ctx_complete_pct, "%)"))
      }
    }
    if (ctx_partial_isolates > 0) {
      # create a more detailed description for partial cases.
      partial_description <- "Incomplete set of genes encoding cholera toxin"
      if (ctx_both_incomplete > 0 && ctx_mixed_partial > 0) {
        partial_description <- paste0(partial_description)
      } else if (ctx_both_incomplete > 0 && ctx_mixed_partial == 0) {
        partial_description <- paste0(partial_description, " (both *ctxA* and *ctxB* incomplete)")
      } else {
        partial_description <- paste0(partial_description, " (*ctxA* present + *ctxB* incomplete/absent OR vice versa OR both genes incomplete)")
      }
      ctx_summary <- c(ctx_summary, paste0(partial_description, " detected in ", ctx_partial_isolates, " of all ", total_isolates, " isolates (", ctx_partial_pct, "%)"))
    }
    if (ctx_absent_isolates > 0) {
      ctx_summary <- c(ctx_summary, paste0("No cholera toxin genes detected in ", ctx_absent_isolates, " of all ", total_isolates, " isolates (", ctx_absent_pct, "%)."))
    }
    # output CT summary.
    cat(paste(ctx_summary, collapse = " | "))
  } else {
    cat("Cholera toxin gene information not available.")
  }
} else {
  cat("Key Virulence profile information not available.")
}
```

\textbf{Sequence Type (ST) \& Serogroup (Additional 7PET Markers):}
```{r st-serogroup, results='asis'}
if (!is.null(typing_clean)) {
  # ST info.
  st_col_names <- c("mlst_st_o1_o139_pub_mlst", "MLST ST (O1/O139 (PubMLST))", "mlst_st_non_o1_o139_pub_mlst", "MLST ST (Non-O1/O139 (PubMLST))", "mlst_st", "ST", "st", "sequence_type")
  st_col <- NULL
  for (col_name in st_col_names) {
    if (col_name %in% names(typing_clean)) {
      st_col <- col_name
      break
    }
  }
  if (!is.null(st_col)) {
    # get all ST data (including NAs).
    st_data <- typing_clean[[st_col]]
    st_total <- length(st_data)
    # count valid (non-NA) ST assignments.
    valid_st_data <- st_data[!is.na(st_data) & st_data != "" & st_data != " "]
    valid_st_total <- length(valid_st_data)
    # count 7PET-associated STs.
    pandemic_sts <- c(69, 515, "69", "515")
    pandemic_st_count <- sum(valid_st_data %in% pandemic_sts, na.rm = TRUE)
    # count non-7PET STs.
    non_pandemic_st_count <- valid_st_total - pandemic_st_count
    # count unassigned STs.
    unassigned_st_count <- st_total - valid_st_total
    # print 7PET ST information.
    if (pandemic_st_count > 0) {
      pandemic_pct <- format_pct_value(pandemic_st_count/st_total*100)
      cat(paste0(pandemic_st_count, " of all ", st_total, " isolate", ifelse(st_total > 1, "s", ""), 
                " (", pandemic_pct, "%) assigned to 7PET-associated STs (ST69/ST515)"))
      # add non-7PET ST information.
      if (non_pandemic_st_count > 0) {
        non_pandemic_pct <- format_pct_value(non_pandemic_st_count/st_total*100)
        cat(paste0(". ", non_pandemic_st_count, " of all ", st_total, " isolate", ifelse(st_total > 1, "s", ""), 
                  " (", non_pandemic_pct, "%) assigned to non-7PET STs"))
      }
      # add unassigned ST information.
      if (unassigned_st_count > 0) {
        unassigned_pct <- format_pct_value(unassigned_st_count/st_total*100)
        cat(paste0(" | ", unassigned_st_count, " of all ", st_total, " isolate", ifelse(st_total > 1, "s", ""), 
                  " (", unassigned_pct, "%) unassigned to any ST"))
      }
    } else {
      # no 7PET STs found.
      if (valid_st_total > 0) {
        valid_pct <- format_pct_value(valid_st_total/st_total*100)
        cat(paste0(valid_st_total, " of all ", st_total, " isolate", ifelse(st_total > 1, "s", ""), 
                  " (", valid_pct, "%) assigned to non-7PET STs"))
      }
      if (unassigned_st_count > 0) {
        unassigned_pct <- format_pct_value(unassigned_st_count/st_total*100)
        cat(paste0(" | ", unassigned_st_count, " of all ", st_total, " isolate", ifelse(st_total > 1, "s", ""), 
                  " (", unassigned_pct, "%) unassigned to any ST"))
      }
    }
  } else {
    cat("ST information not available")
  }
  # serogroup information.
  serogroup_cols <- grep("serogroup", names(typing_clean), ignore.case = TRUE, value = TRUE)
  if (length(serogroup_cols) > 0) {
    serogroup_col <- serogroup_cols[1]
    # get all serogroup data (including NAs).
    serogroup_data <- typing_clean[[serogroup_col]]
    total_isolates_serogroup <- length(serogroup_data)
    # count valid (non-NA) serogroup assignments.
    valid_serogroup_data <- serogroup_data[!is.na(serogroup_data) & serogroup_data != "" & serogroup_data != " "]
    valid_serogroup_total <- length(valid_serogroup_data)
    # count 7PET-associated serogroups.
    epidemic_serogroups_list <- c("O1", "O139")
    epidemic_serogroup_count <- sum(valid_serogroup_data %in% epidemic_serogroups_list, na.rm = TRUE)
    # count non-7PET serogroups.
    non_epidemic_serogroup_count <- valid_serogroup_total - epidemic_serogroup_count
    # count unassigned serogroups.
    unassigned_serogroup_count <- total_isolates_serogroup - valid_serogroup_total
    cat(" | ")
    # print 7PET serogroup information.
    if (epidemic_serogroup_count > 0) {
      epidemic_pct <- format_pct_value(epidemic_serogroup_count/total_isolates_serogroup*100)
      cat(paste0(epidemic_serogroup_count, " of all ", total_isolates_serogroup, " isolate", ifelse(total_isolates_serogroup > 1, "s", ""), 
                " (", epidemic_pct, "%) assigned to 7PET-associated serogroups (O1/O139)"))
      # add non-7PET serogroup information.
      if (non_epidemic_serogroup_count > 0) {
        non_epidemic_pct <- format_pct_value(non_epidemic_serogroup_count/total_isolates_serogroup*100)
        cat(paste0("; ", non_epidemic_serogroup_count, " of all ", total_isolates_serogroup, " isolate", ifelse(total_isolates_serogroup > 1, "s", ""), 
                  " (", non_epidemic_pct, "%) assigned to non-7PET serogroups"))
      }
    } else {
      # no 7PET serogroups found.
      if (valid_serogroup_total > 0) {
        valid_pct <- format_pct_value(valid_serogroup_total/total_isolates_serogroup*100)
        cat(paste0(valid_serogroup_total, " of all ", total_isolates_serogroup, " isolate", ifelse(total_isolates_serogroup > 1, "s", ""), 
                  " (", valid_pct, "%) assigned to non-7PET serogroups"))
      }
    }
    # add unassigned serogroup information.
    if (unassigned_serogroup_count > 0) {
      unassigned_pct <- format_pct_value(unassigned_serogroup_count/total_isolates_serogroup*100)
      cat(paste0(" | ", unassigned_serogroup_count, " of all ", total_isolates_serogroup, " isolate", ifelse(unassigned_serogroup_count > 1, "s", ""), 
                " (", unassigned_pct, "%) unassigned to any serogroup."))
    }
  } else {
    cat(" | Serogroup information not available.")
  }
} else {
  cat("ST and serogroup information not available.")
}
```


```{r amr-profile, results='asis'}
# only say "observed" when working w/ phenotypic data - bc thats actual lab-confirmed resistance, unlike genotypic data which is a bioinformatic prediction.
is_observed <- any(df_metadata$AMR_RESISTANCE_SOURCE == "OBSERVED", na.rm = TRUE)
if (is_observed) {
  cat("\\textbf{Frontline AMR Score:} ")
} else {
  cat("\\textbf{Frontline AMR Score (Predicted):} ")
}

if ("AMR_RESISTANCE_SCORE" %in% names(df_metadata)) {
  # the isolate set for this section is every analysed isolate, resolved from the antibiotics export rather than
  # from df_metadata. The per-antibiotic counts below already come from amr_data (all analysed isolates), so taking
  # the denominator from the private metadata - which can describe fewer isolates than were sequenced - produced
  # impossible statements like "Across all 24 isolates ... azithromycin (32 isolates resistant)". Both halves of the
  # sentence now count over the same set.
  frontline_all <- resolve_frontline_scores(
    if (!is.null(amr_data)) {
      amr_all_name_col <- find_name_column(amr_data)
      if (is.null(amr_all_name_col)) character(0) else as.character(amr_data[[amr_all_name_col]])
    } else character(0),
    amr_data = amr_data, metadata = df_metadata)
  # fall back to the metadata-attached scores if the antibiotics export yielded no usable isolate names at all.
  if (frontline_all$n_requested == 0) {
    meta_scores_all <- df_metadata$AMR_RESISTANCE_SCORE
    frontline_all <- list(scores = meta_scores_all, n_requested = length(meta_scores_all),
                          n_scored = sum(!is.na(meta_scores_all)), n_unscored = sum(is.na(meta_scores_all)),
                          unscored = character(0))
  }
  total_amr_assessed <- frontline_all$n_requested
  source_word <- if (is_observed) "observed (phenotypic)" else "predicted (genotypic)"

  # PER-ANTIBIOTIC BREAKDOWN - genotype (Pathogenwatch-predicted) only, from amr_data. built self-contained here and styled to match the Level 2 reports Key AMR Summary.
  antibiotic_clause <- "antibiotic resistance data is incomplete"
  if (!is.null(amr_data)) {
    doxy_col <- which(tolower(names(amr_data)) %in% c("doxycycline", "dox", "doxy"))
    azi_col <- which(tolower(names(amr_data)) %in% c("azithromycin", "azm", "azi"))
    cipro_col <- which(tolower(names(amr_data)) %in% c("ciprofloxacin", "cip", "cipro"))
    if (length(doxy_col) > 0 && length(azi_col) > 0 && length(cipro_col) > 0) {
      antibiotic_counts <- list(
        doxycycline = c(resistant = sum(toupper(amr_data[[doxy_col[1]]]) == "RESISTANT", na.rm = TRUE),
                        intermediate = sum(toupper(amr_data[[doxy_col[1]]]) == "INTERMEDIATE", na.rm = TRUE)),
        azithromycin = c(resistant = sum(toupper(amr_data[[azi_col[1]]]) == "RESISTANT", na.rm = TRUE),
                         intermediate = sum(toupper(amr_data[[azi_col[1]]]) == "INTERMEDIATE", na.rm = TRUE)),
        ciprofloxacin = c(resistant = sum(toupper(amr_data[[cipro_col[1]]]) == "RESISTANT", na.rm = TRUE),
                          intermediate = sum(toupper(amr_data[[cipro_col[1]]]) == "INTERMEDIATE", na.rm = TRUE))
      )
      antibiotic_parts <- c()
      for (ab in names(antibiotic_counts)) {
        ab_resistant <- antibiotic_counts[[ab]]["resistant"]
        ab_intermediate <- antibiotic_counts[[ab]]["intermediate"]
        if (ab_resistant > 0 || ab_intermediate > 0) {
          antibiotic_parts <- c(antibiotic_parts,
                               paste0(ab, " (", ab_resistant, " ", if(ab_resistant == 1) "isolate" else "isolates", " resistant, ",
                                     ab_intermediate, " ", if(ab_intermediate == 1) "isolate" else "isolates", " partially resistant)"))
        }
      }
      antibiotic_clause <- if (length(antibiotic_parts) > 0) {
        paste(antibiotic_parts, collapse = ", ")
      } else {
        "no isolates showed resistance or partial resistance to any of the 3 frontline antibiotics"
      }
    }
  } else {
    antibiotic_clause <- "no AMR data is available"
  }
  cat(paste0("Across all ", total_amr_assessed, " ", if(total_amr_assessed == 1) "isolate" else "isolates",
            ", ", source_word, " resistance to the 3 GTFCC-recommended frontline antibiotics for cholera ",
            "(doxycycline, azithromycin, and ciprofloxacin) was as follows: ", antibiotic_clause, ". "))

  # FRONTLINE AMR SCORE DISTRIBUTION - plain score/3 numbers rather than a prose description of what each score is equivalent to, since a score like 1.5 doesnt map onto one unique antibiotic combination. 
  score_breakdown <- describe_amr_score_breakdown(frontline_all$scores)
  no_data_count <- frontline_all$n_unscored
  score_parts <- c()
  if (nrow(score_breakdown) > 0) {
    for (i in seq_len(nrow(score_breakdown))) {
      sb_score <- score_breakdown$score[i]
      sb_count <- score_breakdown$count[i]
      score_parts <- c(score_parts,
                      paste0(sb_score, "/3 for ", sb_count, " ", if(sb_count == 1) "isolate" else "isolates",
                            " (", format_pct_value(sb_count/total_amr_assessed*100), "%)"))
    }
  }
  if (no_data_count > 0) {
    no_data_verb <- if (no_data_count == 1) "has" else "have"
    score_parts <- c(score_parts, paste0(no_data_count, " ", if(no_data_count == 1) "isolate" else "isolates",
                                        " ", no_data_verb, " no AMR resistance data available (",
                                        format_pct_value(no_data_count/total_amr_assessed*100), "%)"))
  }
  if (length(score_parts) > 0) {
    cat(paste0("This gives a Frontline AMR Score of ", paste(score_parts, collapse = ", "), ". "))
  }
  # add reference statement.
  cat("(*See supplementary information for frontline AMR score criteria*).")
} else {
  cat("AMR resistance information not available.")
}
```

\textbf{Plasmid Detection:} 
```{r plasmid-profile-neutral, results='asis'}
if (plasmid_detected && plasmid_risk_level != "NONE") {
  # show individual plasmid type counts & co-occurrence.
  if (exists("plasmid_types") && nrow(plasmid_types) > 0) {
    # function to create sentence-style plasmid descriptions.
    create_plasmid_sentence <- function(inc_name, count, total_isolates) {
      # extract the incompatibility group (e.g., "C" from "IncC-1").
      if (grepl("^Inc", inc_name, ignore.case = TRUE)) {
        inc_group <- gsub("^Inc([A-Z]+).*", "\\1", inc_name, ignore.case = TRUE)
        safe_name <- gsub("_", "-", inc_name, fixed = TRUE)
        percentage <- format_pct_value(count/total_isolates * 100)
        return(paste0(count, " of all ", total_isolates, " isolate", ifelse(total_isolates > 1, "s", ""), 
                     " ha", ifelse(count == 1, "s", "ve"), 
                     " Incompatibility type ", inc_group, " (", safe_name, ") plasmid", ifelse(count > 1, "s", ""), " (", percentage, "%)"))
      } else {
        # handle non-Inc plasmids.
        safe_name <- gsub("_", "-", inc_name, fixed = TRUE)
        percentage <- format_pct_value(count/total_isolates * 100)
        return(paste0(count, " of all ", total_isolates, " isolate", ifelse(total_isolates > 1, "s", ""), 
                     " ha", ifelse(count == 1, "s", "ve"), " ", safe_name, " plasmid", ifelse(count > 1, "s", ""), " (", percentage, "%)"))
      }
    }
    # get clean inctyper data.
    inctyper_clean <- inctyper_data %>% 
      janitor::clean_names() %>%
      filter(!is.na(inc_match) & inc_match != "" & inc_match != "No")
    # use total_samples_submitted instead of isolate_count to get all samples.
    total_samples_for_plasmid <- total_samples_submitted
    # count unique isolates that have each specific plasmid type.
    individual_counts <- inctyper_clean %>%
      group_by(inc_match) %>%
      summarise(isolate_count = n_distinct(genome_name), .groups = "drop") %>%
      arrange(desc(isolate_count))
    # create sentence-style descriptions for each plasmid type.
    plasmid_sentences <- sapply(1:nrow(individual_counts), function(i) {
      plasmid_type <- individual_counts$inc_match[i]
      count <- individual_counts$isolate_count[i]
      return(create_plasmid_sentence(plasmid_type, count, total_samples_for_plasmid))
    })
    # join sentences with periods and spaces.
    cat(paste(plasmid_sentences, collapse = ". "))
    # check for co-occurrence if there are multiple plasmid types.
    has_cooccurrence_info <- FALSE
    if (nrow(individual_counts) > 1) {
      # find isolates that have multiple plasmid types.
      isolates_with_multiple <- inctyper_clean %>%
        group_by(genome_name) %>%
        summarise(
          plasmid_types = list(unique(inc_match)),
          type_count = n_distinct(inc_match),
          .groups = "drop"
        ) %>%
        filter(type_count > 1)
      # only show co-occurrence section if there are actually isolates with multiple plasmids.
      if (nrow(isolates_with_multiple) > 0) {
        has_cooccurrence_info <- TRUE
        total_multi <- nrow(isolates_with_multiple)
        isolates_with_single <- length(unique(inctyper_clean$genome_name)) - total_multi
        # add co-occurrence summary with proper verb agreement.
        cat(" | ", total_multi, " isolate", ifelse(total_multi > 1, "s", ""), 
            ifelse(total_multi == 1, " carries", " carry"), 
            " multiple plasmid types", sep='')
        if (isolates_with_single > 0) {
          cat(" and ", isolates_with_single, " isolate", ifelse(isolates_with_single > 1, "s", ""), 
              ifelse(isolates_with_single == 1, " carries", " carry"), 
              " single plasmid types", sep='')
        }
        cat(".")  
      }
    }
    # add full stop after first sentence only if no co-occurrence info was added.
    if (!has_cooccurrence_info && length(plasmid_sentences) > 0) {
      cat(".")
    }
  } else {
    # fallback.
    safe_summary <- gsub("_", "-", plasmid_summary, fixed = TRUE)
    cat(safe_summary)
  }
} else {
  cat("No plasmids detected.")
}
```

\textbf{Genetic Diversity Analysis:} 
```{r genetic-diversity-analysis, results='asis'}

# get the SNP matrix from the params.
snp_matrix <- params$sample_data$value$snp_matrix


# check if we have SNP data to work with first.
if (!is.null(snp_matrix)) {
  if (is.data.frame(snp_matrix) && ncol(snp_matrix) > 1) {
    snp_values <- as.matrix(snp_matrix[, -1])
  } else {
    snp_values <- snp_matrix
  }
  # proper matrix with multiple isolates.
  if (is.matrix(snp_values) && nrow(snp_values) > 1) {
    # extract lower triangle to avoid counting pairs twice (since A-B = B-A).
    snp_values[upper.tri(snp_values, diag = TRUE)] <- NA
    snp_vec <- as.vector(snp_values)[!is.na(as.vector(snp_values))]
    # only continue if we have actual SNP distance values.
    if (length(snp_vec) > 0) {
      # calculate basic stats we need.
      total_pairs <- length(snp_vec)
      min_distance <- min(snp_vec, na.rm = TRUE)
      max_distance <- max(snp_vec, na.rm = TRUE)
      median_distance <- median(snp_vec, na.rm = TRUE)
      # use IQR range instead of full range - more robust to outliers.
      q25 <- quantile(snp_vec, 0.25, na.rm = TRUE)
      q75 <- quantile(snp_vec, 0.75, na.rm = TRUE)
      # figure out how many isolates were dealing with from the matrix dimensions.
      total_isolates <- nrow(snp_values)
      # determine the genetic diversity level based on median.
      diversity_level <- case_when(
        median_distance <= 2 ~ "very low (median $\\leq$ 2 SNPs)",
        median_distance <= 5 ~ "low (median $\\leq$ 5 SNPs)",
        median_distance <= 20 ~ "moderate (median $\\leq$ 20 SNPs)",
        median_distance <= 50 ~ "high (median $\\leq$ 50 SNPs)",
        TRUE ~ "very high (median >50 SNPs)"
      )
      # count pairs in different genetic relationship categories for context.
      identical_pairs <- sum(snp_vec == 0, na.rm = TRUE)
      very_close_pairs <- sum(snp_vec >= 1 & snp_vec <= 2, na.rm = TRUE)  # very closely related.
      close_pairs <- sum(snp_vec >= 3 & snp_vec <= 5, na.rm = TRUE)        # closely related.
      related_pairs <- sum(snp_vec >= 6 & snp_vec <= 20, na.rm = TRUE)   # related.
      # check if we have evidence of closely related isolates.
      closely_related_evidence <- (identical_pairs + very_close_pairs + close_pairs) > 0
      # building the main diversity sentence using IQR (InterQuartile Range - 25%-75%) instead of min-max.
      snp_sentence <- glue(
        "SNP difference analysis between all {total_isolates} isolates revealed {diversity_level} genetic diversity, with typical SNP differences of {format_snp_count(q25)} - {format_snp_count(q75)} SNPs (IQR; median: {format_snp_count(median_distance)} SNPs)"
      )
      # add genetic relationship context if we found closely-related pairs.
      if (closely_related_evidence) {
        # calculate what percentage of isolate pairs are closely related.
        total_close_pairs <- identical_pairs + very_close_pairs + close_pairs
        total_possible_pairs <- (total_isolates * (total_isolates - 1)) / 2
        close_percentage <- round((total_close_pairs / total_possible_pairs) * 100, 1)
        # describe overall pattern with appropriate language based on %.
        relationship_context <- if (close_percentage >= 80) {
          glue("and most isolates being very closely genetically related ({format_pct_value(close_percentage)}% of isolate pairs are $\\leq$ 5 SNPs apart)")
        } else if (close_percentage >= 50) {
          glue("and many isolates showing close genetic relationships ({format_pct_value(close_percentage)}% of isolate pairs are $\\leq$ 5 SNPs apart)")
        } else if (close_percentage >= 25) {
          glue("and some isolates showing close genetic relationships ({format_pct_value(close_percentage)}% of isolate pairs are $\\leq$ 5 SNPs apart)")  
        } else if (close_percentage >= 10) {
          glue("and a few isolates showing close genetic relationships ({format_pct_value(close_percentage)}% of isolate pairs are $\\leq$ 5 SNPs apart)")
        } else {
          glue("and minimal close genetic relationships detected ({format_pct_value(close_percentage)}% of isolate pairs are $\\leq$ 5 SNPs apart)")
        }
        # combine main sentence with the relationship context.
        snp_sentence <- paste0(snp_sentence, ", ", relationship_context)
      }
      # add the final period and output the complete sentence.
      cat(snp_sentence)
      cat(".")
    } else {
      # no valid SNP data in the matrix.
      cat("Insufficient SNP data for genetic diversity calculation.")
    }
  } else {
    # not enough isolates for meaningful comparison.
    cat("Insufficient isolates for pairwise SNP comparison.")
  }
} else {
  # no SNP matrix data available at all.
  cat("SNP distance data not available.")
}
# include a reference to interactive maps in level 1 & level 2 reports.
cat(" (*See level 1 or level 2 reports for an interactive map of isolates, and supplementary information for SNP distance interpretation*).")
```


```{r custom-background-section, results='asis'}
# custom background section.
if (params$add_background_section && !is.null(params$background_content) && 
    nchar(trimws(params$background_content)) > 0) {
  cat("\\section{", toupper(params$background_title), "}\n\n")
  background_text <- trimws(params$background_content)
  # basic text processing for LaTeX.
  background_text <- gsub("&", "\\\\&", background_text)
  background_text <- gsub("%", "\\\\%", background_text)
  background_text <- gsub("\\$", "\\\\$", background_text)
  background_text <- gsub("#", "\\\\#", background_text)
  background_text <- gsub("_", "\\\\_", background_text)
  background_text <- gsub("\n\n+", "\n\n", background_text)
  background_text <- gsub("\n", "\n\n", background_text)
  cat(background_text)
  cat("\n\n")
}
```


\section{GEOGRAPHIC DISTRIBUTION}

```{r create-map, fig.width=6.5, fig.height=5.0, dpi=300, out.width='100%', message=FALSE, warning=FALSE}
# GEOGRAPHIC DISTRIBUTION MAP (mapping code here was optimised using Claude Opus 5).
#
# the sizing and framing logic for the map lives in utils.R (compute_map_layout() & friends) so it can be tested against every dataset shape without rendering. 
# this chunk is essentially just assembly: prepare the per-site table, get a layout, draw it.
tryCatch({
  if (all(c("latitude", "longitude") %in% names(df_metadata))) {
    # clean & validate coordinate data.
    metadata <- df_metadata %>%
      filter(!is.na(latitude) & !is.na(longitude)) %>%
      filter(latitude >= -90 & latitude <= 90) %>%
      filter(longitude >= -180 & longitude <= 180) %>%
      rename(LATITUDE = latitude, LONGITUDE = longitude)
    # resolve AMR resistance if it hasnt been already, and band the score for the pie slices.
    if (!"AMR_RESISTANCE_SCORE" %in% names(metadata)) {
      message("No AMR_RESISTANCE_SCORE found, resolving now")
      metadata <- resolve_amr_resistance(metadata)
    }
    if (nrow(metadata) == 0) {
      stop("No valid coordinates found")
    }
    # clean & prep resistance level data, using the exact score value (all 7: 0/0.5/1/1.5/2/2.5/3) as the pie-slice category rather
    # than amr_resistance_band()'s coarse 4-group flooring, which absorbed 0.5/1.5/2.5 scores into the band below. round() guards
    # against floating-point drift before converting to the character keys used as column names.
    score_level_order <- c("0", "0.5", "1", "1.5", "2", "2.5", "3", "NOT_AVAILABLE")
    metadata$AMR_SCORE_LEVEL <- as.character(round(metadata$AMR_RESISTANCE_SCORE, 1))
    metadata$AMR_SCORE_LEVEL[is.na(metadata$AMR_SCORE_LEVEL)] <- "NOT_AVAILABLE"
    # aggregate data by location & exact resistance score level.
    location_summary <- metadata %>%
      group_by(LATITUDE, LONGITUDE, AMR_SCORE_LEVEL) %>%
      summarise(count = n(), .groups = 'drop') %>%
      pivot_wider(names_from = AMR_SCORE_LEVEL, values_from = count, values_fill = 0) %>%
      rowwise() %>%
      mutate(total = sum(c_across(-c(LATITUDE, LONGITUDE)), na.rm = TRUE)) %>%
      ungroup() %>%
      as.data.frame()
    # get resistance level column names - pivot_wider orders columns by first appearance in the data, not numerically, so re-order
    # against score_level_order to keep the legend and pie slices in 0 -> 3 -> NOT_AVAILABLE order.
    amr_columns <- setdiff(names(location_summary), c("LATITUDE", "LONGITUDE", "total"))
    amr_columns <- intersect(score_level_order, amr_columns)
    # scatterpie needs at least 2 columns to build a wedge from - where every isolate has the same score, a zero-width second slice
    # keeps the pie drawing as a full circle.
    if (length(amr_columns) < 2) {
      location_summary$DUMMY <- 0
      amr_columns <- c(amr_columns, "DUMMY")
    }
    # colour scheme - the true continuous viridis gradient (amr_resistance_colour() in utils.R) sampled at all 7 possible score
    # values rather than AMR_RESISTANCE_COLOURS' 4 coarse swatches, plus a neutral grey for isolates with no AMR data at all.
    amr_score_colours_full <- c(
      "0" = amr_resistance_colour(0), "0.5" = amr_resistance_colour(0.5),
      "1" = amr_resistance_colour(1), "1.5" = amr_resistance_colour(1.5),
      "2" = amr_resistance_colour(2), "2.5" = amr_resistance_colour(2.5),
      "3" = amr_resistance_colour(3), "NOT_AVAILABLE" = "#9E9E9E"
    )
    amr_colors <- c(amr_score_colours_full, "DUMMY" = "#FFFFFF")
    amr_colors <- amr_colors[names(amr_colors) %in% c(amr_columns, "DUMMY")]
    amr_score_labels <- c("0" = "0/3 (none)", "0.5" = "0.5/3",
                          "1" = "1/3", "1.5" = "1.5/3",
                          "2" = "2/3", "2.5" = "2.5/3",
                          "3" = "3/3 (full)",
                          "NOT_AVAILABLE" = "No AMR data")

    # ---- FIXED LAYOUT GEOMETRY -------------------------------------------------------------------
    # Absolute sizes in millimetres. Every strip except the map row has a fixed height and the legend column a fixed width, so the map
    # panel is identical in every report regardless of the data, the title length, or how many score levels are present.
    legend_levels <- setdiff(amr_columns, "DUMMY")
    n_lv   <- length(legend_levels)
    n_col  <- min(4, max(1, n_lv))
    n_row  <- ceiling(n_lv / n_col)

    FIG_W_IN     <- 6.5   # measured \textwidth of this document (469.755pt = 6.50in).
    FIG_H_IN     <- 5.0
    LEGEND_W_MM  <- 30
    HEADER_H_MM  <- 13
    # the fill-legend strip only reserves the height it needs - four or fewer score levels fit on one row, and holding back a two-row
    # strip for them wasted 6mm that the map panel can have instead.
    FILLLEG_H_MM <- if (n_row <= 1) 12 else 18
    CAPTION_H_MM <- 5
    # analytic fallback, used only if the measurement pass below fails for any reason.
    fallback_panel <- c(FIG_W_IN * 25.4 - LEGEND_W_MM,
                        FIG_H_IN * 25.4 - HEADER_H_MM - FILLLEG_H_MM - CAPTION_H_MM)

    blank_theme <- theme_void() + theme(plot.margin = margin(0, 0, 0, 0))

    # ---- HEADER / CAPTION STRIPS -----------------------------------------------------------------
    # The Frontline AMR Score is genotype-derived only. Stated rather than computed: the score never carries an OBSERVED source in the
    # main display, so branching on AMR_RESISTANCE_SOURCE here could only produce a title that contradicts the design.
    dynamic_title <- paste0("Geographic Distribution of ", nrow(metadata),
                            " Isolates by Predicted (Genotypic) Frontline AMR Score")
    title_wrapped <- paste(utils::head(strwrap(dynamic_title, width = 74), 2), collapse = "\n")

    make_header <- function(sub_text) {
      ggplot() +
        annotate("text", x = 0.5, y = 0.95, label = title_wrapped, fontface = "bold",
                 size = 3.1, hjust = 0.5, vjust = 1, lineheight = 1.05, colour = "black") +
        annotate("text", x = 0.5, y = 0.14, label = sub_text,
                 size = 2.15, hjust = 0.5, vjust = 0.5, colour = "grey30") +
        coord_cartesian(xlim = c(0, 1), ylim = c(0, 1), expand = FALSE) + blank_theme
    }
    caption_plot <- ggplot() +
      annotate("text", x = 0.5, y = 0.5,
               label = "(See level 1 or level 2 reports for an interactive map of isolates)",
               size = 2.0, fontface = "italic", hjust = 0.5, vjust = 0.5, colour = "grey40") +
      coord_cartesian(xlim = c(0, 1), ylim = c(0, 1), expand = FALSE) + blank_theme

    # ---- FILL LEGEND -----------------------------------------------------------------------------
    # Drawn by hand rather than collected from the map's own guide, so its height is a known constant instead of growing a row whenever
    # a dataset contains more score levels. geom_point() swatches are used because point size is absolute (mm), so they stay square.
    #
    # Column pitch is derived from the longest label rather than a fixed 1/4 of the figure - spreading four short labels evenly across
    # a 165mm strip left ~20mm of dead space between each, which read as unrelated items rather than as one scale.
    fig_w_mm    <- FIG_W_IN * 25.4
    swatch_mm   <- 3.0
    label_mm    <- max(nchar(amr_score_labels[legend_levels])) * 1.35
    pitch_mm    <- swatch_mm + 2.0 + label_mm + 5.0
    pitch       <- pitch_mm / fig_w_mm
    block_start <- max(0.01, (1 - n_col * pitch) / 2)
    lv_df  <- data.frame(
      level = legend_levels,
      col   = ((seq_len(n_lv) - 1) %% n_col) + 1,
      row   = ceiling(seq_len(n_lv) / n_col)
    )
    lv_df$x <- block_start + (lv_df$col - 1) * pitch
    lv_df$y <- if (n_row <= 1) 0.30 else c(0.42, 0.10)[lv_df$row]
    fill_legend_plot <- ggplot() +
      annotate("text", x = block_start, y = if (n_row <= 1) 0.78 else 0.82,
               label = "Frontline AMR Score (genotypic predictions; doxycycline / azithromycin / ciprofloxacin)",
               fontface = "bold", size = 2.1, hjust = 0, vjust = 0.5, colour = "black") +
      geom_point(data = lv_df, aes(x = x, y = y, fill = level), shape = 22, size = swatch_mm,
                 colour = "black", stroke = 0.3, show.legend = FALSE) +
      geom_text(data = lv_df, aes(x = x + (swatch_mm + 1.6) / fig_w_mm, y = y,
                                  label = amr_score_labels[level]),
                size = 2.0, hjust = 0, vjust = 0.5, colour = "grey15") +
      scale_fill_manual(values = amr_colors, guide = "none") +
      coord_cartesian(xlim = c(0, 1), ylim = c(0, 1), expand = FALSE) + blank_theme

    # ---- COMPOSER --------------------------------------------------------------------------------
    # One function for both the measurement pass and the real render, so the thing measured is structurally identical to the thing drawn.
    compose_map <- function(map_p, size_legend_p, header_p) {
      patchwork::wrap_plots(
        A = header_p, B = map_p, C = size_legend_p, D = fill_legend_plot, E = caption_plot,
        design = "AA\nBC\nDD\nEE",
        widths  = grid::unit(c(1, LEGEND_W_MM), c("null", "mm")),
        heights = grid::unit(c(HEADER_H_MM, 1, FILLLEG_H_MM, CAPTION_H_MM),
                             c("mm", "null", "mm", "mm"))
      )
    }

    # ---- PASS 1: MEASURE THE PANEL ---------------------------------------------------------------
    # Render a skeleton with a free-aspect map placeholder and read the real drawn panel size back out. Costs one throwaway render and
    # no network traffic, and anchors the pie sizing to the panel the map will actually get rather than to a constant that goes stale.
    probe_map <- ggplot() + coord_cartesian(expand = FALSE) + blank_theme
    # the placeholder must be the same KIND of element as the real size legend (a wrap_elements grob, not a ggplot), or the probe
    # measures a layout that differs from the one actually drawn.
    probe_leg <- patchwork::wrap_elements(full = grid::nullGrob())
    # the bounds rule out the composition's outer containers and the full-width strips, so what comes back is the map's own cell - see
    # measure_largest_panel_mm() in utils.R. Wrapped so that any failure here degrades to the analytic fallback rather than taking the
    # whole map down with it: the measurement is an optimisation, and losing it should cost accuracy, not the figure.
    panel_mm <- tryCatch(
      measure_largest_panel_mm(
        compose_map(probe_map, probe_leg, make_header("measuring")), FIG_W_IN, FIG_H_IN,
        max_w_mm = fallback_panel[1] + 1, max_h_mm = fallback_panel[2] + 1),
      error = function(e) {
        message("Panel measurement unavailable (", conditionMessage(e),
                ") - using analytic fallback")
        NULL
      })
    if (is.null(panel_mm) || length(panel_mm) != 2 || any(!is.finite(panel_mm))) {
      panel_mm <- fallback_panel
    }

    # ---- LAYOUT ----------------------------------------------------------------------------------
    lay <- compute_map_layout(location_summary, value_cols = amr_columns,
                              panel_w_mm = panel_mm[1], panel_h_mm = panel_mm[2])
    plot_data <- lay$data

    # a linear scale bar is only meaningful where the map's scale is roughly constant. In Web Mercator the ground distance per plotted
    # metre goes as cos(latitude), so across a continental panel a single bar is substantially wrong at one end - ggspatial itself warns
    # once variation passes 10%. Drawn only where it is accurate, and omitted otherwise.
    panel_lats <- webmercator_to_lonlat(lay$xlim, lay$ylim)$lat
    lat_probe  <- c(panel_lats, if (prod(panel_lats) < 0) 0 else NULL)
    cos_lats   <- cos(lat_probe * pi / 180)
    scale_variation <- max(cos_lats) / min(cos_lats)
    show_scale_bar  <- is.finite(scale_variation) && scale_variation <= 1.10

    extent_km <- diff(lay$xlim) / 1000
    extent_txt <- if (extent_km >= 1000) sprintf("%.0f km across", extent_km) else
                  if (extent_km >= 10) sprintf("%.0f km across", extent_km) else
                  sprintf("%.1f km across", extent_km)
    subtitle_txt <- paste0(
      nrow(metadata), " isolates | ",
      lay$n_display_sites, " site", if (lay$n_display_sites == 1) "" else "s", " shown",
      if (lay$n_sites_merged > 0)
        paste0(" (", lay$n_input_sites, " sampling points, nearby ones combined)") else "",
      " | ", extent_txt)
    header_plot <- make_header(subtitle_txt)

    # ---- SIZE LEGEND -----------------------------------------------------------------------------
    # Built from grid grobs in absolute millimetres rather than as a ggplot with a coordinate system. That is not stylistic: coord_fixed()
    # imposes an aspect constraint on the legend column, which patchwork feeds back into the row height and which left the map panel
    # letterboxed inside its own column. Absolute grid units impose nothing, so the map fills its column exactly.
    #
    # Everything is anchored to the top-left of the column in millimetres, so the drawing is independent of the column's final size.
    # Break selection lives in compute_size_legend_breaks() in utils.R so it stays a pure, testable function of the site counts.
    legend_breaks <- compute_size_legend_breaks(plot_data$total, lay$r_floor_mm, lay$r_ceiling_mm)
    brks  <- legend_breaks$breaks
    brk_r <- legend_breaks$radii

    x_pad  <- 2.0
    cx_mm  <- x_pad + max(brk_r)
    lab_mm <- cx_mm + max(brk_r) + 2.2
    parts  <- list(grid::textGrob(
      "Isolates per site", x = grid::unit(1.2, "mm"), y = grid::unit(1, "npc") - grid::unit(4, "mm"),
      just = c("left", "centre"), gp = grid::gpar(fontface = "bold", fontsize = 6, col = "black")))
    y_cursor <- 10.5
    for (i in seq_along(brk_r)) {
      y_cursor <- y_cursor + brk_r[i]
      yc <- grid::unit(1, "npc") - grid::unit(y_cursor, "mm")
      parts <- c(parts, list(
        grid::circleGrob(x = grid::unit(cx_mm, "mm"), y = yc, r = grid::unit(brk_r[i], "mm"),
                         gp = grid::gpar(fill = "grey78", col = "black", lwd = 0.6)),
        grid::textGrob(format(brks[i], big.mark = ","),
                       x = grid::unit(lab_mm, "mm"), y = yc, just = c("left", "centre"),
                       gp = grid::gpar(fontsize = 5.7, col = "grey15"))))
      y_cursor <- y_cursor + brk_r[i] + 3.0
    }
    size_legend_plot <- patchwork::wrap_elements(
      full = grid::gTree(children = do.call(grid::gList, parts)))

    # ---- THE MAP ---------------------------------------------------------------------------------
    # sorted_by_radius = TRUE is scatterpie's own back-to-front draw ordering, replacing an older three-layer split that also varied
    # alpha per layer - which made an isolate's score render in three different tints depending on pie size. Alpha is now constant.
    build_map <- function(with_tiles) {
      p <- ggplot()
      if (with_tiles) {
        # zoomin stays at ggspatial's default. Raising it by one sharpens the basemap but quadruples the tiles requested per report,
        # which OSM's public tile servers throttle - measured at over five minutes for a wide-extent map. If sharper basemaps become
        # important, the fix is a tile provider with an API key, not a bigger zoomin.
        p <- p + annotation_map_tile(type = "osm", cachedir = if (exists("vibreport_scratch_dir")) vibreport_scratch_dir else tempdir(),
                                     zoomin = 0, progress = "none", alpha = 1)
      }
      p +
        geom_scatterpie(data = plot_data,
                        aes(x = X, y = Y, r = r_m),
                        cols = amr_columns, sorted_by_radius = TRUE,
                        colour = "black", linewidth = 0.18, alpha = 0.85) +
        scale_fill_manual(values = amr_colors, guide = "none") +
        coord_sf(crs = 3857, xlim = lay$xlim, ylim = lay$ylim, expand = FALSE) +
        (if (show_scale_bar)
          annotation_scale(location = "br", width_hint = 0.28, style = "ticks",
                           line_col = "black", text_col = "black", text_cex = 0.55,
                           height = unit(0.12, "cm")) else NULL) +
        annotation_north_arrow(location = "tl", which_north = "true",
                               height = unit(0.6, "cm"), width = unit(0.6, "cm"),
                               style = north_arrow_fancy_orienteering(
                                 fill = c("white", "black"), line_col = "black",
                                 text_col = "black")) +
        blank_theme +
        theme(panel.border = element_rect(colour = "black", fill = NA, linewidth = 0.6),
              legend.position = "none")
    }

    # basemap tiles need network access. If they cannot be fetched the map is still perfectly readable - pie positions, sizes and the
    # scale bar are all independent of the tiles - so fall back to a plain background rather than losing the whole figure.
    ok <- tryCatch({
      print(compose_map(build_map(TRUE), size_legend_plot, header_plot)); TRUE
    }, error = function(e) {
      message("Basemap tiles unavailable (", conditionMessage(e), ") - drawing without tiles")
      FALSE
    })
    if (!ok) {
      print(compose_map(build_map(FALSE), size_legend_plot, header_plot))
    }
  } else {
    # fallback for missing coordinates.
    message("No geographic coordinates available")
    placeholder_map <- ggplot() +
      annotate("rect", xmin = -180, xmax = 180, ymin = -90, ymax = 90, 
               fill = "gray95", color = "gray70") +
      annotate("text", x = 0, y = 20, 
               label = paste("Geographic Distribution Analysis\n\n",
                           nrow(df_metadata), "V. cholerae isolates analysed\n\n",
                           "Coordinate data not available\n",
                           "for spatial visualisation"),
               size = 4, hjust = 0.5, vjust = 0.5, color = "gray40") +
      coord_sf(xlim = c(-180, 180), ylim = c(-90, 90)) +
      theme_void() +
      labs(title = "Geographic Distribution - Data Not Available")
    print(placeholder_map)
  }
}, error = function(e) {
    writeLines(c(
    "=================== MAP ERROR ===================",
    paste("Message:", conditionMessage(e)),
    paste("Class:", paste(class(e), collapse = ", ")),
    paste("Call:", paste(deparse(conditionCall(e)), collapse = " ")),
    "================================================="
  ), con = stderr())
    error_plot <- ggplot() +
    annotate("rect", xmin = -180, xmax = 180, ymin = -90, ymax = 90, 
             fill = "gray95", color = "gray70") +
    annotate("text", x = 0, y = 20, 
             label = paste("Geographic Distribution Analysis\n\n",
                         "Could not generate map visualisation\n",
                         "Error:", e$message),
             size = 4, hjust = 0.5, vjust = 0.5, color = "gray40") +
    coord_sf(xlim = c(-180, 180), ylim = c(-90, 90)) +
    theme_void() +
    labs(title = "Geographic Distribution - Error")
  print(error_plot)
}) 
```


\section{IMPLICATIONS OF FINDINGS}

```{r implications, echo=FALSE, message=FALSE, warning=FALSE, results='asis'}
# GTFCC-focused implications generation based on data analysis:
tryCatch({
  cat("\\textbf{Global Task Force on Cholera Control (GTFCC) Definition:} According to the GTFCC, cholera is defined as 'a disease caused by toxigenic \\textit{Vibrio cholerae} O1 or O139, carrying the \\textit{ctxAB} genes encoding the cholera toxin (CT), linked to the seventh pandemic lineage or any lineage that might emerge with similar properties' (GTFCC (2022) & GTFCC (2024)) [3][4].")
  cat("\n\n")
  cat("\\vspace{0.2cm}")
  cat("\n\n")
  # initialise implications list & order at the very beginning.
  implications <- list()
  implication_order <- c("gtfcc_summary", "amr", "plasmids", "genomic_relationships")
  # get data from params just in case its not already available.
  if (!exists("df_typing") || is.null(df_typing)) {
    df_typing <- params$sample_data$value$typing %>% clean_names()
  }
  if (!exists("df_metadata") || is.null(df_metadata)) {
    df_metadata <- params$metadata %>% clean_names() %>% add_parsed_dates()
  }
  if (!exists("vir") || is.null(vir)) {
    vir <- params$sample_data$value$vir
  }
  if (!exists("snp_matrix") || is.null(snp_matrix)) {
    snp_matrix <- params$sample_data$value$snp_matrix
  }
  # FILTER DATA FOR GTFCC ASSESSMENT IN IMPLICATIONS SECTION:  (this ensures all percentage calculations use quality-passing samples only:
  # create filtered versions of vir and df_typing for accurate GTFCC percentages:
  vir_impl <- vir
  df_typing_impl <- df_typing
  if (exists("samples_passing_quality") && length(samples_passing_quality) > 0 && 
      exists("n_failing_samples") && n_failing_samples > 0) {
    # filter virulence data to samples meeting quality thresholds.
    if (!is.null(vir)) {
      vir_name_col <- NULL
      possible_names <- c("name", "NAME", "Name", "genome_name", "Genome.Name", "sample", "Sample", "id", "ID")
      for (col in possible_names) {
        if (col %in% names(vir)) {
          vir_name_col <- col
          break
        }
      }
      if (!is.null(vir_name_col)) {
        vir_impl <- vir %>% filter(.data[[vir_name_col]] %in% samples_passing_quality)
      }
    }
    # filter typing data to samples meeting quality thresholds.
    if (!is.null(df_typing)) {
      typing_name_col <- NULL
      for (col in possible_names) {
        if (col %in% names(df_typing)) {
          typing_name_col <- col
          break
        }
      }
      if (!is.null(typing_name_col)) {
        df_typing_impl <- df_typing %>% filter(.data[[typing_name_col]] %in% samples_passing_quality)
      }
    }
  }
  # priority 1: GTFCC Definition Assessment - Toxigenic Status (ctxAB genes) - using filtered virulence data (vir_impl) for samples meeting quality thresholds only.
  if (!is.null(vir_impl)) {
    total_isolates <- nrow(vir_impl)
    # check for ctxA and ctxB on a per-isolate basis.
    ctx_complete_isolates <- 0
    ctx_partial_isolates <- 0
    ctx_absent_isolates <- 0
    if ("ctxA" %in% names(vir_impl) && "ctxB" %in% names(vir_impl)) {
      # same .ctx_gene_state() classification as the Key Virulence Profile & the isolates-of-concern section - see there.
      ctxA_state <- .ctx_gene_state(vir_impl$ctxA)
      ctxB_state <- .ctx_gene_state(vir_impl$ctxB)
      ctx_complete_isolates <- sum(ctxA_state == "full" & ctxB_state == "full")
      ctx_absent_isolates   <- sum(ctxA_state == "absent" & ctxB_state == "absent")
      ctx_partial_isolates  <- total_isolates - ctx_complete_isolates - ctx_absent_isolates
    }
  }
  # priority 2: GTFCC Definition Assessment - Lineage Status (7PET) - using filtered typing data (df_typing_impl) for samples meeting quality thresholds only:
  if (!is.null(df_typing_impl)) {
    # find VC column with a case-insensitive search.
    vc_col_name <- NULL
    possible_vc_names <- c("vc", "VC", "Vc", "vC")
    for (col_name in possible_vc_names) {
      if (col_name %in% names(df_typing_impl)) {
        vc_col_name <- col_name
        break
      }
    }
    if (!is.null(vc_col_name)) {
      # using filtered typing data for samples meeting quality thresholds only.
      total_isolates_typing <- nrow(df_typing_impl)
      # count all possible combinations of 7PET lineage markers.
      lineage_combinations <- data.frame(
        vc1 = logical(total_isolates_typing),
        pandemic_st = logical(total_isolates_typing),
        epidemic_serogroup = logical(total_isolates_typing),
        stringsAsFactors = FALSE
      )
      # check VC1 status for EACH isolate.
      lineage_combinations$vc1 <- df_typing_impl[[vc_col_name]] == 1
      # check supporting ST markers for EACH isolate.
      st_col_names <- c("mlst_st_non_o1_o139_pub_mlst", "MLST ST (Non-O1/O139 (PubMLST))")
      for (st_col in st_col_names) {
        if (st_col %in% names(df_typing_impl)) {
          pandemic_sts <- c(69, 515)
          lineage_combinations$pandemic_st <- df_typing_impl[[st_col]] %in% pandemic_sts
          break
        }
      }
      # check supporting serogroup markers for EACH isolate.
      serogroup_col_names <- c("v_cholerae_serogroup", "V. CHOLERAE SEROGROUP")
      for (serogroup_col in serogroup_col_names) {
        if (serogroup_col %in% names(df_typing_impl)) {
          epidemic_serogroups <- c("O1", "O139")
          serogroup_values <- as.character(df_typing_impl[[serogroup_col]])
          lineage_combinations$epidemic_serogroup <- serogroup_values %in% epidemic_serogroups
          break
        }
      }
      # count all the possible combos:
      combo_counts <- list(
        all_three = sum(lineage_combinations$vc1 & lineage_combinations$pandemic_st & lineage_combinations$epidemic_serogroup, na.rm = TRUE),
        vc1_st_only = sum(lineage_combinations$vc1 & lineage_combinations$pandemic_st & !lineage_combinations$epidemic_serogroup, na.rm = TRUE),
        vc1_serogroup_only = sum(lineage_combinations$vc1 & !lineage_combinations$pandemic_st & lineage_combinations$epidemic_serogroup, na.rm = TRUE),
        vc1_only = sum(lineage_combinations$vc1 & !lineage_combinations$pandemic_st & !lineage_combinations$epidemic_serogroup, na.rm = TRUE),
        st_serogroup_no_vc1 = sum(!lineage_combinations$vc1 & lineage_combinations$pandemic_st & lineage_combinations$epidemic_serogroup, na.rm = TRUE),
        st_only_no_vc1 = sum(!lineage_combinations$vc1 & lineage_combinations$pandemic_st & !lineage_combinations$epidemic_serogroup, na.rm = TRUE),
        serogroup_only_no_vc1 = sum(!lineage_combinations$vc1 & !lineage_combinations$pandemic_st & lineage_combinations$epidemic_serogroup, na.rm = TRUE),
        # none.
        none = sum(!lineage_combinations$vc1 & !lineage_combinations$pandemic_st & !lineage_combinations$epidemic_serogroup, na.rm = TRUE)
      )
      # total isolates w/ VC1 (primary criterion).
      total_vc1 <- sum(lineage_combinations$vc1, na.rm = TRUE)
      # store variables for later use in GTFCC summary.
      if (total_vc1 > 0) {
        has_7pet <- TRUE
      } else {
        has_7pet <- FALSE
      }
    } else {
      has_7pet <- FALSE
    }
  }
  # priority 3: calculate basic GTFCC data for enhanced analysis - calculate isolates meeting BOTH complete toxigenic profile AND 7PET lineage criteria using FILTERED data (vir_impl and df_typing_impl) for samples meeting quality thresholds only:
  if (exists("ctx_complete_isolates") && exists("df_typing_impl") && !is.null(df_typing_impl) && 
      exists("vc_col_name") && !is.null(vc_col_name) && !is.null(vir_impl)) {
    # get matching isolate names between filtered virulence & typing data.
    vir_names <- if("NAME" %in% names(vir_impl)) vir_impl$NAME else if("name" %in% names(vir_impl)) vir_impl$name else rownames(vir_impl)
    typing_names <- if("name" %in% names(df_typing_impl)) df_typing_impl$name else if("NAME" %in% names(df_typing_impl)) df_typing_impl$NAME else rownames(df_typing_impl)
    # count isolates that meet BOTH criteria by checking EACH isolate individually.
    both_criteria_isolates <- 0
    total_isolates_summary <- max(length(vir_names), length(typing_names))
    # create a mapping for 7PET status.
    lineage_status <- setNames(df_typing_impl[[vc_col_name]], typing_names)
    # check each isolate for BOTH complete toxigenic profile AND 7PET lineage.
    for (i in 1:nrow(vir_impl)) {
      isolate_name <- vir_names[i]
      ctxA_status <- if("ctxA" %in% names(vir_impl)) vir_impl$ctxA[i] else "Not found"
      ctxB_status <- if("ctxB" %in% names(vir_impl)) vir_impl$ctxB[i] else "Not found"
        # check if this isolate has complete toxigenic profile.
      has_complete_toxigenic <- (ctxA_status == "Present" && ctxB_status == "Present")
      # check if this isolate has 7PET lineage.
      has_7pet_lineage <- if(isolate_name %in% names(lineage_status)) {
        lineage_status[isolate_name] == 1
      } else {
        FALSE
      }
      # count if both criteria are met.
      if (has_complete_toxigenic && has_7pet_lineage) {
        both_criteria_isolates <- both_criteria_isolates + 1
      }
    }
    # calculate percentages.
    both_criteria_pct <- format_pct_value(both_criteria_isolates/total_isolates_summary * 100)
  } else {
    # set defaults for potential missing data.
    both_criteria_isolates <- 0
    total_isolates_summary <- 0
  }
  # helper functions for proper grammar.
  pluralise_isolate <- function(count) {
    if (count == 1) "isolate" else "isolates"
  }
  verb_meet_meets <- function(count) {
    if (count == 1) "meets" else "meet"
  }
  verb_belong_belongs <- function(count) {
    if (count == 1) "belongs" else "belonging"
  }
  verb_is_are <- function(count) {
    if (count == 1) "is" else "are"
  }
  verb_have_has <- function(count) {
    if (count == 1) "has" else "have"
  }
  # making sure that enhanced_results only contains quality-passing samples before we start counting:
  if (exists("samples_passing_quality") && length(samples_passing_quality) > 0) {
    enhanced_results$detailed_results <- enhanced_results$detailed_results[
      names(enhanced_results$detailed_results) %in% samples_passing_quality
    ]
    if (length(enhanced_results$quality_concerns) > 0) {
      enhanced_results$quality_concerns <- enhanced_results$quality_concerns[
        names(enhanced_results$quality_concerns) %in% samples_passing_quality
      ]
    }
  }
  # assessment focusing on definitive vs quality-impacted cases.
  if (exists("enhanced_results") && !is.null(enhanced_results) && length(enhanced_results$detailed_results) > 0) {
    # count the clear categories:
    definitive_gtfcc_cases <- 0      # clean VC1 + ctxAB.
    quality_impacted_gtfcc <- 0      # probable 7PET + ctxAB (confident but quality issues).
    # track the quality-impacted isolates for details.
    quality_impacted_details <- c()
    # names of the isolates meeting the GTFCC definition, so the Geno7PET sublineage sentence below describes exactly this set.
    gtfcc_isolate_names <- c()
    for (isolate_name in names(enhanced_results$detailed_results)) {
      isolate_data <- enhanced_results$detailed_results[[isolate_name]]
      # check if has complete toxigenic profile (ctxA + ctxB).
      has_complete_toxigenic <- (!is.null(isolate_data$supporting_markers) &&
                                !is.null(isolate_data$supporting_markers$has_toxigenic) &&
                                isolate_data$supporting_markers$has_toxigenic)
      if (has_complete_toxigenic) {
        if (isolate_data$category == "definitive") {
          # VC1 + ctxAB = definitive GTFCC.
          definitive_gtfcc_cases <- definitive_gtfcc_cases + 1
          gtfcc_isolate_names <- c(gtfcc_isolate_names, isolate_name)
        } else if (isolate_data$category == "probable") {
          # potentially quality-impacted but confident 7PET + ctxAB = additional GTFCC.
          quality_impacted_gtfcc <- quality_impacted_gtfcc + 1
          gtfcc_isolate_names <- c(gtfcc_isolate_names, isolate_name)
          if (isolate_name %in% names(enhanced_results$quality_concerns)) {
            concern <- enhanced_results$quality_concerns[[isolate_name]]
            issue_type <- if (!is.null(concern$concern_type) && concern$concern_type == "novel") {
              "novel PopPUNK cluster"
            } else {
              "merged PopPUNK cluster"
            }
            cluster_id <- if (!is.null(concern$cluster_assignment)) concern$cluster_assignment else "unknown"
            quality_impacted_details <- c(quality_impacted_details, paste0(isolate_name, " (", issue_type, " ", cluster_id, ")"))
          }
        }
      }
    }
    gtfcc_sublineage_sentence <- ""
    if (length(gtfcc_isolate_names) > 0 && exists("typing_clean")) {
      gtfcc_sublineages <- summarise_geno7pet_sublineages(typing_clean, gtfcc_isolate_names)
      if (gtfcc_sublineages$n_assigned > 0) {
        gtfcc_sublineage_sentence <- paste0(
          " Within the 7PET lineage, Geno7PET sublineage typing of these isolates found that ",
          geno7pet_sublineage_list_text(gtfcc_sublineages$counts),
          if (gtfcc_sublineages$n_undetermined + gtfcc_sublineages$n_unclassifiable > 0) {
            n_unclassifiable_gtfcc <- gtfcc_sublineages$n_undetermined + gtfcc_sublineages$n_unclassifiable
            paste0(", with ", n_unclassifiable_gtfcc,
                   if (n_unclassifiable_gtfcc == 1) " isolate" else " isolates",
                   " unclassifiable at sublineage level")
          } else "",
          "."
        )
      }
    }
    # generating an assessment using isolate_count for proper percentages.
    total_confident_gtfcc <- definitive_gtfcc_cases + quality_impacted_gtfcc
    # use samples meeting quality thresholds count for percentages.
    total_for_percentage_calc <- isolate_count  # quality-passing samples ONLY.
    if (quality_impacted_gtfcc > 0) {
      # found additional cases beyond the standard analysis.
      total_confident_pct <- format_pct_value(total_confident_gtfcc/isolate_count * 100)
      definitive_pct <- format_pct_value(definitive_gtfcc_cases/isolate_count * 100)
      quality_impacted_pct <- format_pct_value(quality_impacted_gtfcc/isolate_count * 100)
      streamlined_text <- paste0(
        "\\textbf{Isolates that Meet the GTFCC Definition - Isolates of Concern:} ", 
        total_confident_gtfcc, " of ", isolate_count, " ", 
        pluralise_isolate(isolate_count), " meeting quality thresholds (", total_confident_pct, "\\%) ",
        verb_meet_meets(total_confident_gtfcc), 
        " the GTFCC definition for cholera (7PET lineage + *ctxA* and *ctxB* (*ctxAB* combined) cholera toxin genes present). ",
        "This includes ", definitive_gtfcc_cases, " ", pluralise_isolate(definitive_gtfcc_cases), 
        " (", definitive_pct, "\\%) ", verb_belong_belongs(definitive_gtfcc_cases), 
        " to the 7PET lineage (PopPUNK cluster VC1) and ", verb_have_has(definitive_gtfcc_cases), 
        " both cholera toxin genes present, ",
        "plus ", quality_impacted_gtfcc, " additional ", pluralise_isolate(quality_impacted_gtfcc), 
        " (", quality_impacted_pct, "\\%) with both cholera toxin genes present but an uncertain lineage assignment, ",
        "however ", verb_is_are(quality_impacted_gtfcc), 
        " inferred to belong to the 7PET lineage based on the additional supporting evidence available."
      )
      # here add specific cases w/ quality issues.
      if (length(quality_impacted_details) > 0) {
        if (length(quality_impacted_details) > 5) {
          # show first 5 & indicate that theres more.
          first_five <- paste(head(quality_impacted_details, 5), collapse = "; ")
          remaining_count <- length(quality_impacted_details) - 5
          streamlined_text <- paste0(
            streamlined_text, " Isolates with uncertain lineage assignments: ", first_five, 
            " and ", remaining_count, " other ", if(remaining_count == 1) "case" else "cases", 
            " (*see supplementary information for more details*)."
          )
        } else {
          # show all cases if theres 5 or fewer.
          streamlined_text <- paste0(
            streamlined_text, " Isolates with uncertain lineage assignments: ", 
            paste(quality_impacted_details, collapse = "; "), "."
          )
        }
      }
      # store the streamlined assessment (with the sublineage sentence, built above).
      implications$gtfcc_streamlined <- paste0(streamlined_text, gtfcc_sublineage_sentence)
      # add data quality caveat if overall quality != acceptable.
      if (!data_quality_acceptable) {
        implications$gtfcc_streamlined <- paste0(
          implications$gtfcc_streamlined, 
          " \\textit{Note: Overall data quality score did not meet threshold ($\\geq$ 1.5/3). These findings should be interpreted with caution.}"
        )
      }
      # update implication order to show this first.
      if (exists("implication_order")) {
        implication_order <- c("gtfcc_streamlined", implication_order)
      }
    } else if (definitive_gtfcc_cases > 0) {
      # all cases are definitive (clean VC1 + toxigenic) - no quality concerns - use isolate_count for percentage as this represents samples meeting quality thresholds.
      definitive_pct <- format_pct_value(definitive_gtfcc_cases/isolate_count * 100)
      streamlined_text <- paste0(
        "\\textbf{Isolates that Meet the GTFCC Definition - Isolates of Concern:} ", 
        definitive_gtfcc_cases, " of ", isolate_count, " ", 
        pluralise_isolate(isolate_count), " meeting quality thresholds (", definitive_pct, "\\%) ", 
        verb_meet_meets(definitive_gtfcc_cases), 
        " the GTFCC definition for cholera (7PET lineage + *ctxA* and *ctxB* (*ctxAB* combined) cholera toxin genes present). ",
        if (definitive_gtfcc_cases == 1) {
          paste0("This isolate is inferred to belong to the 7PET lineage (PopPUNK cluster VC1) and has both cholera toxin genes present.")
        } else {
          paste0("These ", definitive_gtfcc_cases, " isolates are inferred to belong to the 7PET lineage (PopPUNK cluster VC1) and have both cholera toxin genes present.")
        }
      )
      # store streamlined assessment (with the sublineage sentence, built above).
      implications$gtfcc_streamlined <- paste0(streamlined_text, gtfcc_sublineage_sentence)
      # here add data quality caveat if overall quality != acceptable.
      if (!data_quality_acceptable) {
        implications$gtfcc_streamlined <- paste0(
          implications$gtfcc_streamlined, 
          " \\textit{Note: Overall data quality score did not meet threshold ($\\geq$ 1.5/3). These findings should be interpreted with caution.}"
        )
      }
      # update the implication order to show this first.
      if (exists("implication_order")) {
        implication_order <- c("gtfcc_streamlined", implication_order)
      }
    }
  } else {
    # FALLBACK when enhanced_results doesnt exist - generate a BASIC GTFCC statement.
    if (exists("both_criteria_isolates") && both_criteria_isolates > 0) {
      # use isolate_count for % as this represents samples meeting quality thresholds.
      both_criteria_pct <- format_pct_value(both_criteria_isolates/isolate_count * 100)
      fallback_text <- paste0(
        "\\textbf{Isolates that Meet the GTFCC Definition - Isolates of Concern:} ", 
        both_criteria_isolates, " of ", isolate_count, " ", 
        pluralise_isolate(isolate_count), " meeting quality thresholds (", both_criteria_pct, "\\%) ", 
        verb_meet_meets(both_criteria_isolates), 
        " the GTFCC definition for cholera (7PET lineage + *ctxA* and *ctxB* (*ctxAB* combined) cholera toxin genes present)."
      )
      # store fallback assessment.
      implications$gtfcc_streamlined <- fallback_text
      # here add data quality caveat if overall quality != acceptable again.
      if (!data_quality_acceptable) {
        implications$gtfcc_streamlined <- paste0(
          implications$gtfcc_streamlined, 
          " \\textit{Note: Overall data quality score did not meet threshold ($\\geq$ 1.5/3). These findings should be interpreted with caution.}"
        )
      }
      # update the implication order to show this first.
      if (exists("implication_order")) {
        implication_order <- c("gtfcc_streamlined", implication_order)
      }
    }
  }
  # ISOLATES WHICH DO NOT MEET COMPLETE GTFCC DEFINITION FOR A CHOLERA CASE AND REQUIRE FURTHER INVESTIGATION - count isolates that dont meet full GTFCC criteria but have partial evidence.
  if (exists("enhanced_results") && !is.null(enhanced_results) && length(enhanced_results$detailed_results) > 0) {
    # count different categories of non-qualifying cases.
    lineage_only_cases <- 0         # 7PET lineage but incomplete toxigenic.
    toxigenic_only_cases <- 0       # Complete toxigenic but non-7PET lineage.  
    possible_7pet_cases <- 0        # Possible 7PET w/ incomplete evidence.
    no_evidence_cases <- 0         # No 7PET or toxigenic evidence.
    for (isolate_name in names(enhanced_results$detailed_results)) {
      isolate_data <- enhanced_results$detailed_results[[isolate_name]]
      # check toxigenic & lineage statuses.
      has_complete_toxigenic <- (!is.null(isolate_data$supporting_markers) && 
                                !is.null(isolate_data$supporting_markers$has_toxigenic) && 
                                isolate_data$supporting_markers$has_toxigenic)
      has_7pet_evidence <- isolate_data$category %in% c("definitive", "probable", "possible")
      # skip isolates already counted in GTFCC cases (including highly confident novel).
      if (has_complete_toxigenic && isolate_data$category %in% c("definitive", "probable")) {
        next  # already counted as GTFCC cases.
      }
      # categorise non-qualifying cases.
      if (has_7pet_evidence && !has_complete_toxigenic) {
        # has 7PET evidence but incomplete toxigenic profile.
        lineage_only_cases <- lineage_only_cases + 1
      } else if (!has_7pet_evidence && has_complete_toxigenic) {
        # has complete toxigenic but no 7PET evidence.
        toxigenic_only_cases <- toxigenic_only_cases + 1
      } else if (isolate_data$category == "possible" && has_complete_toxigenic) {
        # possible 7PET w/ complete toxigenic - borderline case.
        possible_7pet_cases <- possible_7pet_cases + 1
      } else if (!has_7pet_evidence && !has_complete_toxigenic) {
        # no evidence for either criterion.
        no_evidence_cases <- no_evidence_cases + 1
      }
    }
    # helper function for singular / plural.
    isolate_word <- function(count) {
      if (count == 1) "isolate" else "isolates"
    }
    verb_word <- function(count) {
      if (count == 1) "do" else "do"
    }
    belongs_word <- function(count) {
      if (count == 1) "belongs" else "belong"
    }
    has_word <- function(count) {
      if (count == 1) "has" else "have"
    }
    is_word <- function(count) {
      if (count == 1) "is" else "are"
    }
    shows_word <- function(count) {
      if (count == 1) "shows" else "show"
    }
    # POTENTIAL ISOLATES OF CONCERN: 7PET lineage but no complete cholera toxin profile - the same isolates the orange banner at the top counts, explained in full here since the banner carries only the headline. Same shared paragraph builder as Level 2, in LaTeX.
    if (exists("potential_concern") && potential_concern$n > 0) {
      implications$gtfcc_potential_concern <-
        potential_concern_paragraph(potential_concern, isolate_count, latex = TRUE)
      # slot it in directly after the main GTFCC assessment, ahead of the non-qualifying breakdown.
      if (exists("implication_order")) {
        gtfcc_pos <- which(implication_order == "gtfcc_streamlined")
        if (length(gtfcc_pos) > 0) {
          implication_order <- append(implication_order, "gtfcc_potential_concern", after = gtfcc_pos)
        } else {
          implication_order <- c("gtfcc_potential_concern", implication_order)
        }
      }
    }
    # ISOLATES OF INTEREST: toxigenic O1/O139 isolates confidently outside 7PET - the same isolates the yellow banner counts, explained in full here. Same shared builder as the Level 2 report, in LaTeX.
    if (exists("isolates_of_interest") && isolates_of_interest$n > 0) {
      implications$gtfcc_isolates_of_interest <-
        isolates_of_interest_paragraph(isolates_of_interest, isolate_count, latex = TRUE)
    }
    # non-qualifying cases statement, built in utils.R and shared with the Level 2 report. Accounts for every quality-passing isolate outside the GTFCC count, cross-referencing the ones already described above rather than restating them category by category.
    if (lineage_only_cases > 0 || toxigenic_only_cases > 0 || possible_7pet_cases > 0 || no_evidence_cases > 0) {
      implications$gtfcc_non_qualifying <- non_qualifying_paragraph(
        lineage_only         = lineage_only_cases,
        toxigenic_only       = toxigenic_only_cases,
        unassignable         = possible_7pet_cases,
        no_evidence          = no_evidence_cases,
        total_isolates       = isolate_count,
        potential_concern    = if (exists("potential_concern")) potential_concern else NULL,
        isolates_of_interest = if (exists("isolates_of_interest")) isolates_of_interest else NULL,
        latex                = TRUE,
        heading              = "Isolates Which Do Not Meet the GTFCC Definition:",
        see_other_reports    = TRUE
      )
      # update implication order to show this AFTER the main GTFCC assessment.
      if (exists("implication_order")) {
        gtfcc_pos <- which(implication_order == "gtfcc_streamlined")
        if (length(gtfcc_pos) > 0) {
          implication_order <- append(implication_order, "gtfcc_non_qualifying", after = gtfcc_pos)
        } else {
          implication_order <- c("gtfcc_non_qualifying", implication_order)
        }
      }
    }
  }
  # EXTRACT GTFCC-MEETING SAMPLE NAMES FOR SUBSEQUENT ANALYSES - uses same logic as executive report for consistency...
  gtfcc_meeting_samples <- character(0)
  # use enhanced assessment if available (preferred way).
  if (exists("enhanced_gtfcc_lineage_assessment") && !is.null(vir_impl) && !is.null(df_typing_impl)) {
    enhanced_results_for_implications <- enhanced_gtfcc_lineage_assessment(df_typing_impl, vir_impl)
    if (!is.null(enhanced_results_for_implications) && length(enhanced_results_for_implications$detailed_results) > 0) {
      for (isolate_name in names(enhanced_results_for_implications$detailed_results)) {
        isolate_data <- enhanced_results_for_implications$detailed_results[[isolate_name]]
        # check if has complete toxigenic profile.
        has_complete_toxigenic <- (!is.null(isolate_data$supporting_markers) && 
                                  !is.null(isolate_data$supporting_markers$has_toxigenic) && 
                                  isolate_data$supporting_markers$has_toxigenic)
        # apply the rigorous tiered criteria for GTFCC inclusion.
        if (has_complete_toxigenic) {
          # include definitive cases (clean VC1 assignment).
          if (isolate_data$category == "definitive") {
            gtfcc_meeting_samples <- c(gtfcc_meeting_samples, isolate_name)
          # include probable cases (merged / novel cluster w/ strong supporting evidence).
          } else if (isolate_data$category == "probable") {
            gtfcc_meeting_samples <- c(gtfcc_meeting_samples, isolate_name)
          }
        }
      }
    }
  } else {
    # fallback method - same as executive report also:
    if (!is.null(df_typing_impl) && !is.null(vir_impl)) {
      # find PopPUNK column.
      poppunk_col <- NULL
      for (col in c("poppunk_cluster", "PopPUNK Cluster", "poppunk", "PopPUNK", "cluster", "vc", "VC")) {
        if (col %in% names(df_typing_impl)) {
          poppunk_col <- col
          break
        }
      }
      # find name columns.
      typing_name_col <- NULL
      vir_name_col <- NULL
      possible_name_cols <- c("name", "NAME", "Name", "genome_name", "Genome.Name", 
                             "Genome Name", "sample", "Sample", "id", "ID")
      for (col in possible_name_cols) {
        if (col %in% names(df_typing_impl) && is.null(typing_name_col)) {
          typing_name_col <- col
        }
        if (col %in% names(vir_impl) && is.null(vir_name_col)) {
          vir_name_col <- col
        }
      }
      if (!is.null(poppunk_col) && !is.null(typing_name_col) && !is.null(vir_name_col)) {
        # get 7PET samples (cluster 1, VC1, or merged clusters with 1).
        seven_pet_samples <- df_typing_impl %>%
          filter(.data[[poppunk_col]] %in% c("1", "VC1") | 
                 grepl("^1_|_1_|_1$", as.character(.data[[poppunk_col]]))) %>%
          pull(.data[[typing_name_col]])
        # find ctxA and ctxB columns.
        ctxA_col <- NULL
        ctxB_col <- NULL
        for (col in c("ctxA", "ctxa", "CTxA", "CTXA")) {
          if (col %in% names(vir_impl)) { ctxA_col <- col; break }
        }
        for (col in c("ctxB", "ctxb", "CTxB", "CTXB")) {
          if (col %in% names(vir_impl)) { ctxB_col <- col; break }
        }
        
        if (!is.null(ctxA_col) && !is.null(ctxB_col)) {
          # get toxigenic samples (both ctxA and ctxB present).
          toxigenic_samples <- vir_impl %>%
            filter(.data[[ctxA_col]] == "Present" & .data[[ctxB_col]] == "Present") %>%
            pull(.data[[vir_name_col]])
          # GTFCC-meeting samples = intersection of 7PET and toxigenic.
          gtfcc_meeting_samples <- intersect(seven_pet_samples, toxigenic_samples)
        }
      }
    }
  }
  # remove any dupes.
  gtfcc_meeting_samples <- unique(gtfcc_meeting_samples)
  # ANTIMICROBIAL RESISTANCE ANALYSIS - GTFCC SAMPLES ONLY:
  if (length(gtfcc_meeting_samples) > 0) {
    total_gtfcc <- length(gtfcc_meeting_samples)
    # initialise resistance counts.
    doxy_resistant <- 0
    doxy_intermediate <- 0
    azithro_resistant <- 0
    azithro_intermediate <- 0
    cipro_resistant <- 0
    cipro_intermediate <- 0
    # helper to find the name column in a dataframe.
    find_name_col <- function(df) {
      possible_cols <- c("name", "NAME", "Name", "genome_name", "Genome.Name",
                        "Genome Name", "genome.name", "sample", "Sample", "id", "ID")
      for (col in possible_cols) {
        if (col %in% names(df)) return(col)
      }
      return(NULL)
    }
    data_source_note <- "predicted from genotypic data"
    if (!is.null(params$sample_data$value$amr)) {
      amr_data_full <- params$sample_data$value$amr %>% clean_names()
      name_col_amr <- find_name_col(amr_data_full)
      if (!is.null(name_col_amr)) {
        amr_data_gtfcc <- amr_data_full %>%
          filter(.data[[name_col_amr]] %in% gtfcc_meeting_samples)
        if (nrow(amr_data_gtfcc) > 0) {
          # helper to find antibiotic columns better.
          find_antibiotic_col <- function(df, patterns) {
            all_cols <- names(df)
            for (pattern in patterns) {
              exact_matches <- all_cols[tolower(all_cols) == tolower(pattern)]
              if (length(exact_matches) > 0) return(exact_matches[1])
              partial_matches <- grep(pattern, all_cols, ignore.case = TRUE, value = TRUE)
              if (length(partial_matches) > 0) return(partial_matches[1])
            }
            return(NULL)
          }
          doxy_col <- find_antibiotic_col(amr_data_gtfcc, c("doxycycline", "doxy", "dox"))
          azithro_col <- find_antibiotic_col(amr_data_gtfcc, c("azithromycin", "azithro", "azm", "azi"))
          cipro_col <- find_antibiotic_col(amr_data_gtfcc, c("ciprofloxacin", "cipro", "cip"))
          if (!is.null(doxy_col)) {
            doxy_resistant <- sum(toupper(amr_data_gtfcc[[doxy_col]]) == "RESISTANT", na.rm = TRUE)
            doxy_intermediate <- sum(toupper(amr_data_gtfcc[[doxy_col]]) == "INTERMEDIATE", na.rm = TRUE)
          }
          if (!is.null(azithro_col)) {
            azithro_resistant <- sum(toupper(amr_data_gtfcc[[azithro_col]]) == "RESISTANT", na.rm = TRUE)
            azithro_intermediate <- sum(toupper(amr_data_gtfcc[[azithro_col]]) == "INTERMEDIATE", na.rm = TRUE)
          }
          if (!is.null(cipro_col)) {
            cipro_resistant <- sum(toupper(amr_data_gtfcc[[cipro_col]]) == "RESISTANT", na.rm = TRUE)
            cipro_intermediate <- sum(toupper(amr_data_gtfcc[[cipro_col]]) == "INTERMEDIATE", na.rm = TRUE)
          }
        }
      }
    }
      # building AMR text.
      amr_text <- paste0("\\textbf{Antimicrobial Resistance (Frontline AMR Score, ", data_source_note, "):} ",
                        "Of the ", total_gtfcc, " ", if(total_gtfcc == 1) "isolate" else "isolates",
                        " meeting the GTFCC definition for cholera, predicted resistance to the 3 GTFCC-recommended frontline antibiotics for cholera treatment (doxycycline, azithromycin, and ciprofloxacin [5]) was as follows: ")
      build_amr_text <- function(resistant_count, intermediate_count, antibiotic, total) {
        parts <- c()
        if (resistant_count > 0) {
          pct <- format_pct_value(resistant_count/total*100)
          parts <- c(parts, paste0(resistant_count, " (", pct, "\\%) ",
                                  if(resistant_count == 1) "has" else "have",
                                  " predicted resistance to ", antibiotic))
        }
        if (intermediate_count > 0) {
          pct <- format_pct_value(intermediate_count/total*100)
          parts <- c(parts, paste0(intermediate_count, " (", pct, "\\%) ",
                                  if(intermediate_count == 1) "has" else "have",
                                  " predicted partial resistance to ", antibiotic))
        }
        if (resistant_count == 0 && intermediate_count == 0) {
          return(paste0("none ", if(total == 1) "has" else "have", " predicted resistance to ", antibiotic))
        }
        return(paste(parts, collapse = " and "))
      }
      doxy_text <- build_amr_text(doxy_resistant, doxy_intermediate, "doxycycline", total_gtfcc)
      azithro_text <- build_amr_text(azithro_resistant, azithro_intermediate, "azithromycin", total_gtfcc)
      cipro_text <- build_amr_text(cipro_resistant, cipro_intermediate, "ciprofloxacin", total_gtfcc)
      amr_text <- paste0(amr_text, paste(c(doxy_text, azithro_text, cipro_text), collapse = "; "), ". ")
      # FRONTLINE AMR SCORE DISTRIBUTION for the GTFCC-meeting subset:
      # scores are resolved from the antibiotics export rather than by filtering df_metadata to the GTFCC set.
      # gtfcc_meeting_samples is derived from the 32-row typing/virulence exports while the private metadata can
      # cover fewer isolates, so the old filter dropped any GTFCC isolate with no metadata row - which is how this
      # sentence came to read "a Frontline AMR Score of 1.5/3 for 20 isolates (87%)" under a lead-in naming 23.
      # no_data_count_gtfcc now counts isolates that genuinely cannot be scored, so the clause below reports a real gap.
      {
        frontline_gtfcc <- resolve_frontline_scores(gtfcc_meeting_samples,
                                                    amr_data = params$sample_data$value$amr,
                                                    metadata = df_metadata)
        score_breakdown_gtfcc <- describe_amr_score_breakdown(frontline_gtfcc$scores)
        no_data_count_gtfcc <- frontline_gtfcc$n_unscored
        score_parts_gtfcc <- c()
        if (nrow(score_breakdown_gtfcc) > 0) {
          for (i in seq_len(nrow(score_breakdown_gtfcc))) {
            sb_score <- score_breakdown_gtfcc$score[i]
            sb_count <- score_breakdown_gtfcc$count[i]
            score_parts_gtfcc <- c(score_parts_gtfcc,
                                  paste0(sb_score, "/3 for ", sb_count, " ", if(sb_count == 1) "isolate" else "isolates",
                                        " (", format_pct_value(sb_count/total_gtfcc*100), "\\%)"))
          }
        }
        if (no_data_count_gtfcc > 0) {
          score_parts_gtfcc <- c(score_parts_gtfcc,
                                paste0(no_data_count_gtfcc, " ", if(no_data_count_gtfcc == 1) "isolate has" else "isolates have",
                                      " no AMR resistance data available (",
                                      format_pct_value(no_data_count_gtfcc/total_gtfcc*100), "\\%)"))
        }
        if (length(score_parts_gtfcc) > 0) {
          amr_text <- paste0(amr_text, "This gives a Frontline AMR Score of ", paste(score_parts_gtfcc, collapse = ", "), ". ")
        }
      }
      # add plasmid info INLINE.
      if (!is.null(params$sample_data$value$df_inctyper)) {
        inctyper_data_clean <- params$sample_data$value$df_inctyper %>%
          clean_names()
        # guard against column-name variation before filtering on inc_match - the same guard already used for this filter earlier in this file. Without it a missing column throws inside the outer tryCatch and errorises the whole Implications of Findings section.
        if ("inc_match" %in% names(inctyper_data_clean) && "genome_name" %in% names(inctyper_data_clean)) {
          inctyper_data <- inctyper_data_clean %>%
            filter(!is.na(inc_match) & inc_match != "" & inc_match != "No")
          if (nrow(inctyper_data) > 0) {
            gtfcc_with_plasmids <- length(intersect(unique(inctyper_data$genome_name), gtfcc_meeting_samples))
            if (gtfcc_with_plasmids > 0) {
              amr_text <- paste0(amr_text, "Additionally, mobile genetic elements (plasmids) capable of transmitting drug resistance genes were detected genotypically in ",
                  gtfcc_with_plasmids, " ", if(gtfcc_with_plasmids == 1) "isolate" else "isolates", ". ")
            }
          }
        }
      }
      amr_text <- paste0(amr_text, "(*See supplementary information for AMR status stratification criteria*).")
      # store in implications.
      implications$amr_gtfcc <- amr_text
  }
# GENOMIC RELATIONSHIPS:
  # PART 1: diversity across ALL quality-passing samples & PART 2: counts for GTFCC samples only.
  if (length(gtfcc_meeting_samples) > 0 && !is.null(params$sample_data$value$snp_matrix)) {
    tryCatch({
      snp_matrix_full <- params$sample_data$value$snp_matrix
      # get SNP matrix in proper format.
      if (is.data.frame(snp_matrix_full) && ncol(snp_matrix_full) > 1) {
        snp_row_names <- snp_matrix_full[[1]]
        snp_values_matrix <- as.matrix(snp_matrix_full[, -1])
        rownames(snp_values_matrix) <- snp_row_names
        colnames(snp_values_matrix) <- snp_row_names
      } else {
        snp_row_names <- rownames(snp_matrix_full)
        snp_values_matrix <- as.matrix(snp_matrix_full)
      }
      # filter SNP matrix to GTFCC samples ONLY.
      gtfcc_in_matrix <- intersect(gtfcc_meeting_samples, snp_row_names)
      if (length(gtfcc_in_matrix) > 1) {
        # create filtered matrix w/ ONLY GTFCC samples.
        gtfcc_snp_matrix <- snp_values_matrix[gtfcc_in_matrix, gtfcc_in_matrix]
        gtfcc_snp_matrix <- apply(gtfcc_snp_matrix, 2, as.numeric)
        rownames(gtfcc_snp_matrix) <- gtfcc_in_matrix
        colnames(gtfcc_snp_matrix) <- gtfcc_in_matrix
        # use the actual GTFCC sample count (not just those in SNP matrix).
        total_gtfcc_samples <- length(gtfcc_meeting_samples)
        # find isolates that are genetically identical / closely-related.
        identical_isolates <- c()
        closely_related_isolates <- c()
        # check each isolates relationships to all others.
        for (i in 1:nrow(gtfcc_snp_matrix)) {
          isolate_snps <- gtfcc_snp_matrix[i, ]
          # remove NA values & self-comparison.
          isolate_snps <- isolate_snps[!is.na(isolate_snps) & names(isolate_snps) != rownames(gtfcc_snp_matrix)[i]]
          if (length(isolate_snps) > 0) {
            # check if this isolate is identical to any other isolate (0 SNPs).
            if (any(isolate_snps == 0, na.rm = TRUE)) {
              identical_isolates <- c(identical_isolates, rownames(gtfcc_snp_matrix)[i])
            # if its not identical, check if its closely related (1-5 SNPs) to any other isolate.
            } else if (any(isolate_snps >= 1 & isolate_snps <= 5, na.rm = TRUE)) {
              closely_related_isolates <- c(closely_related_isolates, rownames(gtfcc_snp_matrix)[i])
            }
          }
        }
        # remove dupes.
        identical_isolates <- unique(identical_isolates)
        closely_related_isolates <- unique(closely_related_isolates)
        # calculate diversity stats for GTFCC samples only.
        gtfcc_snp_values <- gtfcc_snp_matrix[upper.tri(gtfcc_snp_matrix)]
        gtfcc_snp_values <- gtfcc_snp_values[!is.na(gtfcc_snp_values)]
        if (length(gtfcc_snp_values) > 0) {
          median_snp_gtfcc <- median(gtfcc_snp_values, na.rm = TRUE)
          q25_gtfcc <- quantile(gtfcc_snp_values, 0.25, na.rm = TRUE)
          q75_gtfcc <- quantile(gtfcc_snp_values, 0.75, na.rm = TRUE)
          # determine diversity level for GTFCC samples.
          diversity_level_gtfcc <- case_when(
            median_snp_gtfcc <= 2 ~ "very low (median ≤ 2 SNPs)",
            median_snp_gtfcc <= 5 ~ "low (median ≤ 5 SNPs)",
            median_snp_gtfcc <= 20 ~ "moderate (median ≤ 20 SNPs)",
            median_snp_gtfcc <= 50 ~ "high (median ≤ 50 SNPs)",
            TRUE ~ "very high (median > 50 SNPs)"
          )
          # count isolates in EACH category.
          identical_count <- length(identical_isolates)
          closely_related_count <- length(closely_related_isolates)
          # build the genomic relationships text - FOCUSED ON GTFCC SAMPLES ONLY.
          genomic_text <- "\\textbf{Genomic Relationships:} "
          # start with GTFCC sample counts:
          genomic_text <- paste0(genomic_text, "Of the ", total_gtfcc_samples, " ", 
                                if(total_gtfcc_samples == 1) "isolate" else "isolates",
                                " meeting the GTFCC definition for cholera, ")
          # add relationship info.
          relationship_parts <- c()
          if (identical_count > 0) {
            relationship_parts <- c(relationship_parts,
              paste0(identical_count, " ", if(identical_count == 1) "isolate is" else "isolates are", 
                     " genetically identical (0 SNPs) to at least one other isolate"))
          }
          if (closely_related_count > 0) {
            relationship_parts <- c(relationship_parts,
              paste0(closely_related_count, " ", if(closely_related_count == 1) "isolate differs" else "isolates differ",
                     " by 1-5 SNPs from at least one other isolate (but ", 
                     if(closely_related_count == 1) "is" else "are", 
                     " not genetically identical to any isolate)"))
          }
          if (length(relationship_parts) > 0) {
            genomic_text <- paste0(genomic_text, paste(relationship_parts, collapse = "; "), ". ")
          } else {
            genomic_text <- paste0(genomic_text, "no isolates show close genetic relationships (0-5 SNPs apart). ")
          }
          # add diversity stats for GTFCC samples.
          genomic_text <- paste0(genomic_text, "Overall genetic diversity is ", diversity_level_gtfcc, 
                                ", with typical SNP differences of ", format_snp_count(q25_gtfcc), "-", format_snp_count(q75_gtfcc), 
                                " SNPs (IQR; median: ", format_snp_count(median_snp_gtfcc), " SNPs). ")
           # add interpretations.
          genomic_text <- paste0(genomic_text, 
                                "Identical isolates and/or isolates differing by few SNPs can indicate recent transmission and/or potential common sources. ")
          # add references to other reports.
          genomic_text <- paste0(genomic_text, 
                                "(*See level 1 or level 2 reports for an interactive map of isolates to explore genomic relationships further*).")
          # store in implications.
          implications$genomic_relationships_gtfcc <- genomic_text
        } else {
          implications$genomic_relationships_gtfcc <- paste0("\\textbf{Genomic Relationships:} Unable to calculate genetic diversity for the ", 
                                                            total_gtfcc_samples, " isolates meeting the GTFCC definition for cholera.")
        }
      } else if (length(gtfcc_in_matrix) == 1) {
        implications$genomic_relationships_gtfcc <- paste0("\\textbf{Genomic Relationships:} Only 1 isolate meeting the GTFCC definition is present in the SNP matrix. Pairwise comparisons require at least 2 isolates.")
      } else {
        implications$genomic_relationships_gtfcc <- paste0("\\textbf{Genomic Relationships:} No isolates meeting the GTFCC definition are present in the SNP matrix.")
      }
    }, error = function(e) {
      message("Error in genomic relationships analysis: ", e$message)
      implications$genomic_relationships_gtfcc <- "\\textbf{Genomic Relationships:} Unable to process SNP data for genetic relationship analysis."
    })
  } else if (length(gtfcc_meeting_samples) > 0) {
    implications$genomic_relationships_gtfcc <- "\\textbf{Genomic Relationships:} SNP matrix not available for genetic relationship analysis."
  } else {
    implications$genomic_relationships_gtfcc <- "\\textbf{Genomic Relationships:} No isolates meet the GTFCC definition for genetic relationship analysis."
  }
  # update implication order: Any new implication key has to appear here or it is silently dropped:
  if (exists("implication_order")) {
    implication_order <- c("gtfcc_streamlined", "gtfcc_potential_concern",
                           "gtfcc_isolates_of_interest", "gtfcc_non_qualifying",
                           "amr_gtfcc", "genomic_relationships_gtfcc")
  }
  # output implications in their priority order.
  if (exists("implications") && is.list(implications) && length(implications) > 0) {
    for (key in implication_order) {
      if (key %in% names(implications) && !is.null(implications[[key]]) && nchar(trimws(implications[[key]])) > 0) {
        cat(implications[[key]])
        cat("\n\n")
        cat("\\vspace{0.2cm}")
        cat("\n\n")
      }
    }
  } else {
    cat("\\textbf{Analysis Status:} No genomic implications could be generated from the available data.")
  }
}, error = function(e) {
  # fallback if error: 
  cat("\\textbf{Public Health Implications}")
  cat("\n\n")
  cat("Unable to generate automated implications due to data processing error.")
  cat("\n\n")
  cat("Error details: ", e$message)
  # debugging.
  message("Error in implications generation: ", e$message)
})
```


```{r custom-conclusions-section, results='asis'}
# custom conclusions section.
if (params$add_conclusions_section && !is.null(params$conclusions_content) && 
    nchar(trimws(params$conclusions_content)) > 0) {
  cat("\\section{", toupper(params$conclusions_title), "}\n\n")
  conclusions_text <- trimws(params$conclusions_content)
  conclusions_text <- gsub("&", "\\\\&", conclusions_text)
  conclusions_text <- gsub("%", "\\\\%", conclusions_text)
  conclusions_text <- gsub("\\$", "\\\\$", conclusions_text)
  conclusions_text <- gsub("#", "\\\\#", conclusions_text)
  conclusions_text <- gsub("_", "\\\\_", conclusions_text)
  conclusions_text <- gsub("\n\n+", "\n\n", conclusions_text)
  conclusions_text <- gsub("\n", "\n\n", conclusions_text)
  cat(conclusions_text)
  cat("\n\n")
}
```

\newpage

\section{SUPPLEMENTARY INFORMATION}

\subsection{DATA QUALITY ASSESSMENT}

```{r data-quality-assessment, results='asis'}

# data quality assessment.
if (total_samples_assessed > 0) {
  cat("\\textbf{Detailed Quality Metrics:} Data quality evaluated across ", isolate_count, " isolates using guideline \\textit{V. cholerae} genomic thresholds. These thresholds can be found in the Vibriowatch CholeraBook [6].\n")
  cat("\n\n")
  cat("\\vspace{0.5em}")
  cat("\n\n")
# add two-phase explanation if samples were excluded:
if (exists("n_failing_samples") && n_failing_samples > 0) {
  cat("\\textbf{Two-Phase Quality Assessment:}\n\n")
  cat("**Phase 1:** All ", total_samples_submitted, " isolates were initially evaluated. ", n_failing_samples, " isolates with $\\geq$ 3 suboptimal quality metrics were excluded from GTFCC assessment and quality score calculation.\n\n")
  cat("**Phase 2:** The remaining ", isolate_count, " isolates meeting quality thresholds are reported below and used for quality score calculation and GTFCC definition evaluation.\n\n")
  cat("**Note:** Descriptive analyses in the Summary of Key Genomic Findings section (lineage, AMR profiles, virulence factors, plasmids, overall genetic diversity) include all ", total_samples_submitted, " isolates regardless of quality metrics, while GTFCC-based assessments in the Implications of Findings section use only the ", isolate_count, " quality-passing isolates.\n\n")
  cat("\\vspace{0.5em}\n\n")
}
  # helper function for singular / plural.
  isolate_word <- function(count) {
    if (count == 1) "isolate is" else "isolates are"
  }
  # (1) N50 contiguity.
  n50_parts <- c()
  if (detailed_metrics$n50$excellent > 0) {
    n50_parts <- c(n50_parts, paste0(detailed_metrics$n50$excellent, " ", isolate_word(detailed_metrics$n50$excellent), " within optimal range (>250 kb)"))
  }
  if (detailed_metrics$n50$good > 0) {
    n50_parts <- c(n50_parts, paste0(detailed_metrics$n50$good, " ", isolate_word(detailed_metrics$n50$good), " within acceptable range (150-250 kb)"))
  }
  if (detailed_metrics$n50$poor > 0) {
    n50_parts <- c(n50_parts, paste0(detailed_metrics$n50$poor, " ", isolate_word(detailed_metrics$n50$poor), " suboptimal (<150 kb)"))
  }
  if (length(n50_parts) > 0) {
    cat("(1) \\textbf{N50 Contiguity:} ", paste(n50_parts, collapse = "; "), ".\n", sep = "")
    cat("\n\n")
    cat("\\vspace{0.5em}")
    cat("\n\n")
  }
  # (2) assembly fragmentation.
  contigs_parts <- c()
  if (detailed_metrics$contigs$excellent > 0) {
    contigs_parts <- c(contigs_parts, paste0(detailed_metrics$contigs$excellent, " ", isolate_word(detailed_metrics$contigs$excellent), " within optimal range (<700 contigs)"))
  }
  if (detailed_metrics$contigs$good > 0) {
    contigs_parts <- c(contigs_parts, paste0(detailed_metrics$contigs$good, " ", isolate_word(detailed_metrics$contigs$good), " within acceptable range (700-800 contigs)"))
  }
  if (detailed_metrics$contigs$poor > 0) {
    contigs_parts <- c(contigs_parts, paste0(detailed_metrics$contigs$poor, " ", isolate_word(detailed_metrics$contigs$poor), " suboptimal (>800 contigs)"))
  }
  if (length(contigs_parts) > 0) {
    cat("(2) \\textbf{Assembly Fragmentation:} ", paste(contigs_parts, collapse = "; "), ".\n", sep = "")
    cat("\n\n")
    cat("\\vspace{0.5em}")
    cat("\n\n")
  }
  # (3) genome length.
  length_parts <- c()
  if (detailed_metrics$length$excellent > 0) {
    length_parts <- c(length_parts, paste0(detailed_metrics$length$excellent, " ", isolate_word(detailed_metrics$length$excellent), " within optimal range (3.3-5.3 Mb)"))
  }
  if (detailed_metrics$length$acceptable > 0) {
    length_parts <- c(length_parts, paste0(detailed_metrics$length$acceptable, " ", isolate_word(detailed_metrics$length$acceptable), " within acceptable range (3.1-3.3 Mb or 5.3-5.5 Mb)"))
  }
  if (detailed_metrics$length$poor > 0) {
    length_parts <- c(length_parts, paste0(detailed_metrics$length$poor, " ", isolate_word(detailed_metrics$length$poor), " outside acceptable ranges (<3.1 Mb or >5.5 Mb)"))
  }
  if (length(length_parts) > 0) {
    cat("(3) \\textbf{Genome Length:} ", paste(length_parts, collapse = "; "), ".\n", sep = "")
    cat("\n\n")
    cat("\\vspace{0.5em}")
    cat("\n\n")
  }
  # (4) GC content.
  gc_parts <- c()
  if (detailed_metrics$gc$excellent > 0) {
    gc_parts <- c(gc_parts, paste0(detailed_metrics$gc$excellent, " ", isolate_word(detailed_metrics$gc$excellent), " within optimal range (41.3-48.6\\%)"))
  }
  if (detailed_metrics$gc$acceptable > 0) {
    gc_parts <- c(gc_parts, paste0(detailed_metrics$gc$acceptable, " ", isolate_word(detailed_metrics$gc$acceptable), " within acceptable range (40-41.3\\% or 48.6-50\\%)"))
  }
  if (detailed_metrics$gc$poor > 0) {
    gc_parts <- c(gc_parts, paste0(detailed_metrics$gc$poor, " ", isolate_word(detailed_metrics$gc$poor), " outside acceptable ranges (<40\\% or >50\\%)"))
  }
  if (length(gc_parts) > 0) {
    cat("(4) \\textbf{GC Content:} ", paste(gc_parts, collapse = "; "), ".\n", sep = "")
    cat("\n\n")
    cat("\\vspace{0.5em}")
    cat("\n\n")
  }
  cat("\\textbf{Data Quality Score Calculation:} The overall data quality score (0-3 scale) is calculated by evaluating all ", total_samples_assessed, " isolates across the four quality metrics listed above. For each metric, isolates are categorised as optimal (weighted 1.0), acceptable (weighted 0.5), or suboptimal (weighted 0.0) based on thresholds specific to *V. cholerae*. A metric-specific score is calculated by averaging these weights across all isolates. The four metric scores (N50, contigs, genome length, GC content) are then averaged together and multiplied by 3 to produce the final data quality score. This summary statistic determines data quality status: $\\geq$ 2.0 = Data quality thresholds have been met, $\\geq$ 1.5 = Data quality thresholds have been met however genomic findings should be interpreted with caution, $<$ 1.5 = Data quality thresholds have not been met and genomic findings may be unreliable.\n")
  cat("\n\n")
  cat("\\vspace{0.5em}")
  # quality implications.
  if (assembly_quality_score >= 2.0) {
    cat("\n\nOverall assessment of the data across all isolates indicates that data quality thresholds have been met (score: ", assembly_quality_score, "/3).", sep = "")
    cat("\n\n")
    cat("\\vspace{0.5em}")
  } else if (assembly_quality_score >= 1.5) {
    cat("\n\nOverall assessment of the data across all isolates indicates that data quality thresholds have been met, however genomic findings should be interpreted with caution (score: ", assembly_quality_score, "/3).", sep = "")
    cat("\n\n")
    cat("\\vspace{0.5em}")
  } else {
    cat("\n\nOverall assessment of the data across all isolates indicates that data quality thresholds have not been met (score: ", assembly_quality_score, "/3). Genomic findings may be unreliable and should be interpreted with caution. They should also be validated through independent methods.", sep = "")
    cat("\n\n")
    cat("\\vspace{0.5em}")
  }
  # outlier reporting.
  if (length(outlier_samples) > 0) {
    cat("\n\n\\textbf{Isolates Excluded from GTFCC Assessment Due to Data Quality Concerns and Requiring Technical Review:} ")
    if (length(outlier_samples) <= 5) {
      cat(paste(outlier_samples, collapse = ", "))
    } else {
      cat(paste(head(outlier_samples, 3), collapse = ", "), " and ", length(outlier_samples) - 3, " additional isolates - See level 1/level 2 reports for full list")
    }
    cat(" ($\\geq$ 3 suboptimal metrics across N50, contig count, genome length, and GC content). These isolates may require validation using external methods/workfows before their GTFCC status can be determined.\n", sep="")
    cat("\n\n")
    cat("\\vspace{0.5em}")
  }
  # 7PET SNP Distance Quality Check - ONLY SHOW IF NO WARNING IN KEY FINDINGS - if theres a sequencing quality concern, its already displayed prominently; only show the "all clear" message here in supplementary when distances are normal.
  if (!snp_quality_warning_high_level && !is.null(params$sample_data$value$snp_matrix) && !is.null(params$sample_data$value$typing)) {
    snp_matrix <- params$sample_data$value$snp_matrix
    df_typing_snp <- params$sample_data$value$typing %>% clean_names()
    vc_col_name <- NULL
    possible_vc_names <- c("vc", "VC", "Vc", "vC")
    for (col_name in possible_vc_names) {
      if (col_name %in% names(df_typing_snp)) {
        vc_col_name <- col_name
        break
      }
    }
    if (!is.null(vc_col_name)) {
      # identify 7PET isolates.
      pet_isolates_snp <- df_typing_snp %>%
        filter(!is.na(.data[[vc_col_name]])) %>%
        filter(
          .data[[vc_col_name]] == "1" | 
          .data[[vc_col_name]] == "VC1" |
          grepl("^1_", as.character(.data[[vc_col_name]]))
        )
      total_7pet <- nrow(pet_isolates_snp)
      if (total_7pet > 1) {  # we need at least 2 isolates  for pairwise comparisons.
        # get names.
        name_col_snp <- NULL
        possible_name_cols <- c("name", "NAME", "genome_name", "Genome Name", "genome.name", "isolate", "id")
        for (col in possible_name_cols) {
          if (col %in% names(pet_isolates_snp)) {
            name_col_snp <- col
            break
          }
        }
        if (!is.null(name_col_snp) && is.data.frame(snp_matrix) && ncol(snp_matrix) > 1) {
          pet_names_snp <- pet_isolates_snp[[name_col_snp]]
          isolate_col_snp <- names(snp_matrix)[1]
          # filter SNP matrix to 7PET isolates only.
          pet_snp_matrix_check <- snp_matrix %>%
            filter(.data[[isolate_col_snp]] %in% pet_names_snp) %>%
            select(all_of(isolate_col_snp), any_of(pet_names_snp))
          if (nrow(pet_snp_matrix_check) > 1 && ncol(pet_snp_matrix_check) > 1) {
            # count pairwise comparisons w/ SNP distance >= 104.
            snp_values_check <- as.matrix(pet_snp_matrix_check[, -1])
            # calculate total possible pairwise comparisons.
            total_pairs <- (nrow(pet_snp_matrix_check) * (nrow(pet_snp_matrix_check) - 1)) / 2
            if (total_pairs > 0) {
              # all SNP distances within expected range (if we got here, theres no warning).
              cat("\n\n\\textbf{7PET Lineage SNP Distance Check:} All ", total_pairs, " pairwise comparisons between ", total_7pet, " predicted 7PET lineage isolates (PopPUNK cluster 1 or merged PopPUNK cluster (e.g. 1_981_836)) show SNP distances $<$ 104, consistent with the expected clonal diversity for this highly clonal lineage (outbreak isolates typically differ by 0-20 SNPs).", sep = "")
            }
          }
        }
      }
    }
  }
} else {
  cat("\\textbf{Data Quality:} Assembly statistics not available for quality assessment.")
}
cat("\n\n")
```

\subsection{SNP DISTANCE INTERPRETATION}

\textbf{Interpretation of pairwise SNP distances in \textit{V. cholerae} 7PET:} The 7PET lineage evolves clonally, accumulating roughly 1--4 SNPs per core genome per year [10--12], so pairwise SNP distances may provide insight into the likely timing of divergence between isolates. Distances of 0--2 SNPs may be suggestive of recent transmission; 3--5 SNPs could be suggestive of transmission within approximately one year; 6--10 SNPs may represent older transmission events; 11--20 SNPs may be consistent with divergence over several years; 21--50 SNPs may reflect divergence over a longer period, or separate introductions of related strains; and distances greater than 50 SNPs may reflect distinct sub-lineages or unrelated introductions [10--12].

\vspace{0.5em}

\textbf{Limitations:} These ranges are guidelines rather than strict cutoffs, as natural variation, recombination and sequencing noise may affect SNP distances. They describe what a given genetic distance may be consistent with; they cannot on their own establish whether two isolates are epidemiologically linked, which requires case and exposure data.

\subsection{FRONTLINE AMR SCORE CRITERIA}

```{r amr-status-stratification-criteria, results='asis', echo=FALSE, warning=FALSE, message=FALSE}

if ("AMR_RESISTANCE_SCORE" %in% names(df_metadata)) {
  score_values <- c("3", "2.5", "2", "1.5", "1", "0.5", "0")
  score_counts <- setNames(
    sapply(score_values, function(s) sum(df_metadata$AMR_RESISTANCE_SCORE == as.numeric(s), na.rm = TRUE)),
    score_values
  )
  total_count <- nrow(df_metadata)
  # helper function for singular / plural again.
  isolate_word <- function(count) {
    if (count == 1) "isolate" else "isolates"
  }
} else {
  score_values <- c("3", "2.5", "2", "1.5", "1", "0.5", "0")
  score_counts <- setNames(rep(0, length(score_values)), score_values)
  total_count <- 0
}
# helper to print a "**Score of X/3:** N isolates (Y%) in this dataset." header line, used by every score section below.
cat_score_header <- function(score_key, label) {
  count <- score_counts[[score_key]]
  if (count > 0) {
    pct <- format_pct_value(count/total_count * 100)
    cat('**', label, ':** ', count, " ", isolate_word(count), " (", pct, "\\%) in this dataset.\n", sep = "")
  } else {
    cat('**', label, ':** No isolates in this dataset.\n', sep = "")
  }
  cat('\n')
}


# opening statement.
cat("**What is the Frontline AMR Score?** It is an objective, 0-3 score calculated solely from Pathogenwatch's genomic predictions and solely from predicted resistance to these 3 GTFCC-recommended frontline antibiotics for cholera treatment. No other antibiotic tested in the uploaded Antibiotics.csv contributes to this score:\n")
cat('\n')
cat("\\vspace{0.5em}")
cat('\n')
cat('• **Doxycycline (DOX)** - frontline antibiotic treatment for adults\n')
cat('\n')
cat('• **Azithromycin (AZM)** - preferred for children and pregnant women\n')
cat('\n')
cat('• **Ciprofloxacin (CIP)** - previously widely used; now monitored for rising resistance\n')
cat('\n')
cat("\\vspace{0.5em}")
cat('\n')
cat("**How the score is calculated:** for each of the 3 antibiotics above, an isolate scores 1 point if predicted fully resistant, 0.5 points if predicted to have partial (intermediate) resistance, and 0 points if no resistance is predicted. These 3 per-antibiotic values are summed to give the final score out of 3 (e.g. resistant to 2 antibiotics plus partial resistance to the third = 1 + 1 + 0.5 = 2.5/3), so isolates with a higher score are predicted to have fewer remaining frontline treatment options.\n")
cat('\n')
cat("\\vspace{0.5em}")
cat('\n')


# score of 3.
cat_score_header("3", "Score of 3/3")
cat('• Full predicted resistance to all three frontline antibiotics: DOX + AZM + CIP\n')
cat('\n')
cat('• None of the three frontline antibiotics tested are predicted to be effective against these isolates\n')
cat('\n')
cat("\\vspace{0.5em}")
cat('\n')


# score of 2.5.
cat_score_header("2.5", "Score of 2.5/3")
cat('• Full predicted resistance to two of the three frontline antibiotics, plus partial resistance to the third\n')
cat('\n')
cat('• The remaining frontline antibiotic may retain partial predicted effectiveness against these isolates\n')
cat('\n')
cat("\\vspace{0.5em}")
cat('\n')


# score of 2.
cat_score_header("2", "Score of 2/3")
cat('• Equivalent to full predicted resistance to two of the three frontline antibiotics, OR full predicted resistance to one frontline antibiotic plus predicted partial resistance to the other two\n')
cat('\n')
cat("\\vspace{0.5em}")
cat('\n')


# score of 1.5.
cat_score_header("1.5", "Score of 1.5/3")
cat('• Equivalent to full predicted resistance to one frontline antibiotic plus partial resistance to a second, OR partial predicted resistance to all three frontline antibiotics\n')
cat('\n')
cat("\\vspace{0.5em}")
cat('\n')


# score of 1.
cat_score_header("1", "Score of 1/3")
cat('• Equivalent to full predicted resistance to only one of the three frontline antibiotics, OR partial predicted resistance to two of the three frontline antibiotics\n')
cat('\n')
cat("\\vspace{0.5em}")
cat('\n')


# score of 0.5.
cat_score_header("0.5", "Score of 0.5/3")
cat('• Predicted partial resistance to exactly one of the three frontline antibiotics, and no resistance - full or partial - to the other two\n')
cat('\n')
cat('• All three frontline antibiotics tested remain at least partially effective against these isolates\n')
cat('\n')
cat("\\vspace{0.5em}")
cat('\n')


# score of 0.
cat_score_header("0", "Score of 0/3, no frontline resistance detected")
cat('• No predicted resistance, full or partial, to DOX, AZM, or CIP\n')
cat('\n')
cat('• All three frontline antibiotics tested remain fully effective against these isolates\n')
cat('\n')
cat("\\vspace{0.5em}")
cat('\n')
cat("As a genomic report card, this score always reflects Pathogenwatch's predicted resistance calls only - it does not incorporate laboratory-observed (AST or MIC testing) results, even where these have been supplied in the private metadata. Any laboratory-observed phenotypic data supplied is instead compared against Pathogenwatch's predictions in the separate phenotype-genotype concordance section, so you can check whether your laboratory results agree with Pathogenwatch's genomic predictions.\n")
cat('\n')
cat("\\vspace{0.5em}")
cat('\n')
cat("This AMR resistance framework aligns with recommendations from the World Health Organization (WHO) and Global Task Force on Cholera Control (GTFCC) for cholera case management and antimicrobial surveillance [5][9]. In their 2022 Interim Technical Note titled 'Use of antibiotics for the treatment and control of cholera', the GTFCC states that 'given that all antibiotics used against cholera have had documented resistance, the choice of empiric antibiotic should be guided by sensitivity to the local *V. cholerae* strain. When documented to be susceptible, doxycycline is the first choice of treatment for all patients: adults, including pregnant women, and children. Ciprofloxacin or azithromycin can be used as alternatives in situations where there is doxycycline resistance. Erythromycin and tetracycline are less preferred options [5].'\n")
cat('\n')
cat("\\vspace{0.5em}")
cat('\n')
cat('**Partial Resistance:** Partial resistance indicates that incomplete genetic components of an antimicrobial resistance mechanism are detected in an isolate. These isolates are predicted to exhibit reduced antibiotic susceptibility but may not confer complete resistance. The phenotypic expression of partial resistance can be variable. For detailed information on detected resistance mechanisms, refer to the AMR genotype heatmap in the level 1 and level 2 reports.\n')
```

\subsection{ADDITIONAL VIRULENCE CONTRIBUTORS}

```{r additional-virulence-contributors, results='asis', echo=FALSE, warning=FALSE, message=FALSE}
if (!is.null(vir_impl)) {
  # newer Pathogenwatch outputs report the whole VPI-1 island, older outputs report the TCP cluster on its own - use whichever the file has.
  vpi_col_names <- c("VPI-1 genomic island", "VPI-1.genomic.island", "VPI.1.genomic.island")
  tcp_col_names <- c("TCP cluster", "TCP.cluster", "tcp_cluster", "TCP_cluster")
  tcp_col <- NULL
  for (col_name in c(vpi_col_names, tcp_col_names)) {
    if (col_name %in% names(vir_impl)) {
      tcp_col <- col_name
      break
    }
  }
  is_vpi <- !is.null(tcp_col) && tcp_col %in% vpi_col_names
  feature_name <- if (is_vpi) "VPI-1 pathogenicity island" else "TCP colonisation gene cluster"
  # introductory text acknowledging cholera toxin already covered.
  cat("Cholera toxin gene (\\textit{ctxAB}) data has been presented in the main body of this report. In toxigenic *V. cholerae*, there are two key virulence factors that drive cholera disease: cholera toxin (encoded by *ctxAB* genes) delivered by the lysogenic bacteriophage CTXΦ, and the toxin-coregulated pilus (TCP) (encoded by the TCP gene cluster). The TCP gene cluster is found on pathogenicity island VPI-1 [7][8]. Because TCP is essential both for host colonisation and for the spread of CTXΦ, it can play a major role in the persistence of virulent strains, making the presence or absence of VPI-1 a key target for genomic surveillance.\n")
  cat("\n\n")
  if (!is.null(tcp_col)) {
    total_isolates_tcp <- nrow(vir_impl)
    tcp_complete <- sum(vir_impl[[tcp_col]] == "Present", na.rm = TRUE)
    tcp_incomplete <- sum(vir_impl[[tcp_col]] == "Incomplete", na.rm = TRUE)
    tcp_absent <- total_isolates_tcp - tcp_complete - tcp_incomplete
    tcp_complete_pct <- format_pct_value(tcp_complete/total_isolates*100)
    tcp_incomplete_pct <- format_pct_value(tcp_incomplete/total_isolates*100)
    tcp_absent_pct <- format_pct_value(tcp_absent/total_isolates*100)
    # helper function for singular / plural.
    isolate_word <- function(count) {
      if (count == 1) "isolate" else "isolates"
    }
    # build VPI-1 / TCP data sentences:
    tcp_data_parts <- c()
    if (tcp_complete > 0) {
      if (tcp_complete == 1) {
        tcp_data_parts <- c(tcp_data_parts, paste0(tcp_complete, " isolate (", tcp_complete_pct, "\\%) has a complete ", feature_name))
      } else {
        tcp_data_parts <- c(tcp_data_parts, paste0(tcp_complete, " isolates (", tcp_complete_pct, "\\%) have a complete ", feature_name))
      }
    }
    if (tcp_incomplete > 0) {
      if (tcp_incomplete == 1) {
        tcp_data_parts <- c(tcp_data_parts, paste0(tcp_incomplete, " isolate (", tcp_incomplete_pct, "\\%) has an incomplete ", feature_name))
      } else {
        tcp_data_parts <- c(tcp_data_parts, paste0(tcp_incomplete, " isolates (", tcp_incomplete_pct, "\\%) have an incomplete ", feature_name))
      }
    }
    if (tcp_absent > 0) {
      if (tcp_absent == 1) {
        tcp_data_parts <- c(tcp_data_parts, paste0(tcp_absent, " isolate (", tcp_absent_pct, "\\%) has no detectable ", feature_name))
      } else {
        tcp_data_parts <- c(tcp_data_parts, paste0(tcp_absent, " isolates (", tcp_absent_pct, "\\%) have no detectable ", feature_name))
      }
    }
    # output the VPI-1 / TCP data as a sentence.
    if (length(tcp_data_parts) > 0) {
      heading <- if (is_vpi) "VPI-1 Pathogenicity Island Analysis:" else "TCP Colonisation Gene Cluster Analysis:"
      cat("\\textbf{", heading, "} Of ", total_isolates, " ", isolate_word(total_isolates), " analysed, ", paste(tcp_data_parts, collapse = "; "), ".\n", sep = "")
    }
    # VPI-1 carries more than the TCP cluster, so an incomplete island does not necessarily mean an incomplete TCP cluster.
    if (is_vpi && tcp_incomplete > 0) {
      cat("\n\n")
      cat("An incomplete VPI-1 island means that some of the island's genes were not detected. As VPI-1 carries other genes in addition to the TCP gene cluster, this does not necessarily mean that the TCP gene cluster itself is incomplete.\n")
    }
  } else {
    cat("VPI-1 / TCP colonisation gene cluster information not available.")
  }
} else {
  cat("Additional virulence information not available.")
}
```

\subsection{\textit{IN SILICO} PUBLIC HEALTH ASSESSMENT}

```{r methodology-section, results='asis'}
# output the methodology output function.
methodology_output()
```

\subsection{REFERENCES}

```{r references-test, results='asis', echo=FALSE, warning=FALSE, message=FALSE}
# list of references here:
references <- list(
  list(
    authors = "Coghlan, A. (Wellcome Sanger Institute)",
    year = "2023",
    title = "Vibriowatch",
    journal = "Online Tutorial",
    details = "https://vibriowatch.readthedocs.io/en/latest/"
  ),
  list(
    authors = "Centre for Genomic Pathogen Surveillance",
    year = "2023",
    title = "Pathogenwatch: A global platform for genomic surveillance",
    journal = "Online Platform",
    details = "https://pathogen.watch"
  ),
  list(
    authors = "Global Task Force on Cholera Control (GTFCC)",
    year = "2022",
    title = "Cholera-Free Status Documentation, Recognition, Maintenance By The GTFCC",
    journal = "GTFCC Technical Guidelines",
    details = "https://www.gtfcc.org/wp-content/uploads/2022/02/7th-meeting-of-the-gtfcc-working-group-on-surveillance-2022-raoul-kamadjieu.pdf"
  ),
  list(
    authors = "Global Task Force on Cholera Control (GTFCC)",
    year = "2024",
    title = "Guidance Document: Public Health Surveillance for Cholera",
    journal = "GTFCC Technical Guidelines",
    details = "https://www.gtfcc.org/wp-content/uploads/2025/04/public-health-surveillance-for-cholera-guidance-document-2024.pdf"
  ),
  list(
    authors = "Global Task Force on Cholera Control (GTFCC)",
    year = "2022",
    title = "Interim Technical Note - Use of antibiotics for the treatment and control of cholera",
    journal = "GTFCC Technical Guidelines",
    details = "https://www.gtfcc.org/wp-content/uploads/2025/02/gtfcc-technical-note-on-use-of-antibiotics-for-the-treatment-of-cholera.pdf"
  ),
  list(
    authors = "Coghlan, A. (Wellcome Sanger Institute)",
    year = "2023",
    title = "Vibriowatch CholeraBook",
    journal = "Online Tutorial",
    details = "https://cholerabook.readthedocs.io/en/latest/"
  ),
  list(
    authors = "Faruque, S.M., Kamruzzaman, M., et al.",
    year = "2003", 
    title = "Pathogenic Potential of Environmental *Vibrio cholerae* Strains Carrying Genetic Variants of the Toxin-Coregulated Pilus Pathogenicity Island",
    journal = "Infection and Immunity",
    details = "71(2): 1020–1025"
  ),
  list(
    authors = "Kumar, A., et al.",
    year = "2020",
    title = "Vibrio Pathogenicity Island-1: The Master Determinant of Cholera Pathogenesis",
    journal = "Frontiers in Cellular and Infection Microbiology",
    details = "10"
  ),
  list(
    authors = "World Health Organization (WHO)",
    year = "2017",
    title = "Guidelines on cholera control",
    journal = "WHO Guidelines",
    details = "Geneva: World Health Organization"
  ),
  list(
    authors = "Weill, F.-X., et al.",
    year = "2017",
    title = "Genomic history of the seventh pandemic of cholera in Africa",
    journal = "Science",
    details = "358: 785–789"
  ),
  list(
    authors = "Mutreja, A., et al.",
    year = "2011",
    title = "Evidence for several waves of global transmission in the seventh cholera pandemic",
    journal = "Nature",
    details = "477(7365): 462–465"
  ),
  list(
    authors = "Mutreja, A. and Dougan, G.",
    year = "2020",
    title = "Molecular epidemiology and intercontinental spread of cholera",
    journal = "Vaccine",
    details = "38: A46–A51"
  )
)


# output references in nice format:
for (i in 1:length(references)) {
  ref <- references[[i]]
  # Format: [1] Authors (Year). Title. Journal, Details.
  cat(paste0('[', i, '] ', ref$authors, ' (', ref$year, '). ', 
             ref$title, '. *', ref$journal, '*, ', ref$details, '.\n\n'))
}
```

\vspace{0.3cm}

\begin{center}
\textit{For technical details and full genomic analysis, please refer to the level 1 report and the level 2 report.}

\textit{All genomic analyses were performed using the Pathogenwatch platform (https://pathogen.watch) (last tested on v96) [2], a web-based tool for microbial genomic epidemiology developed by the Centre for Genomic Pathogen Surveillance. \textit{Vibrio cholerae} genomic characterisation was carried out using Pathogenwatch's species-specific analysis tools, with isolates placed in their genomic context using the curated Vibriowatch dataset of 6,014 \textit{V. cholerae} genomes and their associated metadata.}

\textit{This report was generated using VibReport, a custom R Shiny application specifically developed for automated cholera genomic surveillance reporting, integrating multiple genomic analysis outputs to provide presentation-ready reports for public health decision-making.}

\textit{VibReport is a research tool only - it is not a diagnostic tool.}
\end{center}
````
