## Supplementary material for "Automated genomic surveillance report cards to enable pathogen control and elimination exemplified by cholera": File S1: manual.html

shrunk


**Text S2: VibReport User Handbook**

**VibReport**

User Handbook

---


---

*A step-by-step guide to generating automated genomic report
cards*

*for* Vibrio cholerae *using VibReport*

---

Prerequisites: Familiarity with Pathogenwatch analysis & basic
*V. cholerae* genomics knowledge.

Recommended reading: Tutorial [https://vibriowatch.readthedocs.io/en/latest/]
and CholeraBook [https://cholerabook.readthedocs.io/en/latest/].

#### Table of Contents

- Quick
  Overview
- What You Need Before You
  Start
  - The VibReport Input Files
    at a Glance
- Part A: Generating
  Your VibReport Input Files
  - Step 1: Create Your
    Private Metadata File
  - Finding GPS
    Coordinates (Latitude & Longitude)
  - Optional (1):
    Adding Laboratory AMR Phenotype Data
  - Optional
    (2): Specifying Which Antimicrobials Were Tested
  - Step
    2: Upload Your Genomes and Metadata to Pathogenwatch
  - Step 3: Wait for Analyses
    to Complete
  - Step 4: Create a Collection
  - Step 5: View Your
    Collection
  - Step
    6: Download your Analysis Output Files from the Collection View
  - Step
    7: Build a Contextual Collection (for the Phylogenetic Tree)
  - 7a. Select a representative
    isolate
  - 7b. Find
    closest relatives via Core Genome Clustering
  - 7c.
    Check for Analysis Isolates in Contextual Collection
  - 7d.
    Refine your Tree
  - 7e. Download the final two
    files
  - Step 8: Check You Have
    All Required Files
- Part B: Generating
  Reports in VibReport
  - Step
    9: Open VibReport
  - Step 10:
    Upload Your Files (Tab 1: Upload & Preview Files)
  - Step
    11: Select Your Report Type (Tab 2: Select Report Type)
  - Step
    12: Generate and Download Your Report (Tab 3: Generate Report)
- Troubleshooting

**Note:** Data-Flo Account
creation is necessary in order for the tool to function. Spelling must
be exact.

*Figure 3 – Geocoder tool
example input format*

Figure 4 – Geocoder Tool upload interface


Figure 5 – Geocoder output with latitude/longitude columns
appended

Click ‘Confirm Report Type & Continue’ to lock in your report
type and move to the final tab.

Figure 31 – Level 1 Report option


Figure 32 – Level 2 Report option


Figure 33 – Level 3 Report option with custom sections


Figure 34 – Executive Summary report option with further
configuration options

#### Step 12: Generate and Download Your Report (Tab 3: Generate Report)

> **a)** Enter a report title and select the report
> date.
>
> **b)** Click Generate Report.
>
> **c)** Once rendering is complete, a download button
> will appear. Click it to save your report.

**Note:** Please be patient
– the more samples in your analysis, the longer rendering may take.
Please do not close the app while it is generating. When a report is
generating the ‘Generate Report’ button will be unavailable.

Figure 35 – Generate Report tab with download ready


---


---

### Troubleshooting

- **Files not auto-sorting on upload?** Check that your
  metadata file is named ‘private\_metadata.csv’, and that your contextual
  metadata file is called ‘Metadata.csv’. Double check that you downloaded
  the correct files from the correct places (data tables display section
  vs. file downloads dropdown). Also, on some machines, when you download
  multiple files with the same name over and over, it can add numbers
  (e.g. Metadata(1).csv, Metadata(2).csv, etc…) – please ensure that you
  remove these numbers from the filenames.
- **Collection will not create?** Pathogenwatch servers
  can be busy. Please wait ~ five minutes and try again.
- **Report fails to generate?** Check the Upload tab for
  any missing files (the app will tell you which ones are missing). Ensure
  your private\_metadata.csv has the required columns (name, year / date,
  latitude, longitude).
- **Tree looks odd (flat / no resolution)?** You may have
  non-7PET isolates in your collection which are obscuring fine-scale
  genomic relationships between clonal 7PET isolates. Recreate the
  contextual collection and remove distantly-related isolates.
- **Geocoder cannot find a location?** Check the spelling
  carefully. Try a larger nearby city if a small village is not
  recognised.
