## Supplementary figures and images for "Automated genomic surveillance report cards to enable pathogen control and elimination exemplified by cholera"

### trinity_college_dublin_logo.png

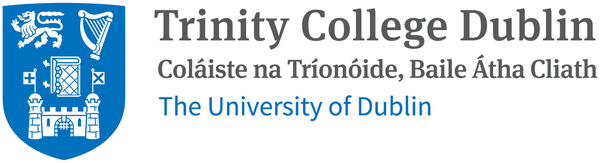

### VibReport_logo.png

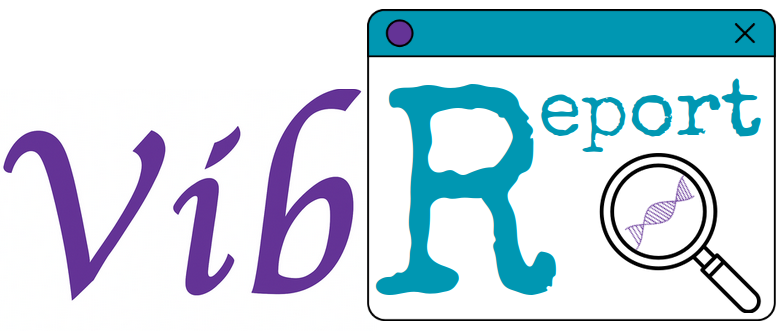

### VibReport_logo.png

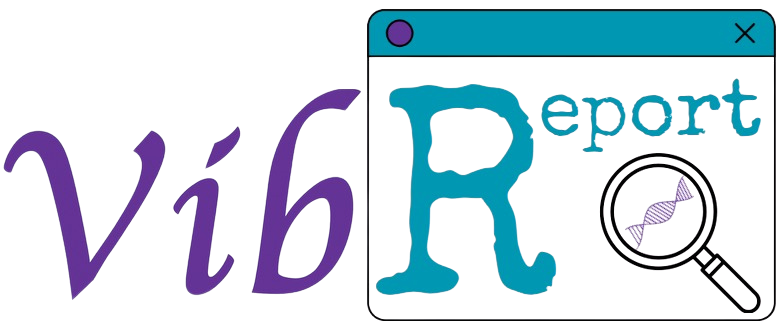

### vibriowatch_logo.png

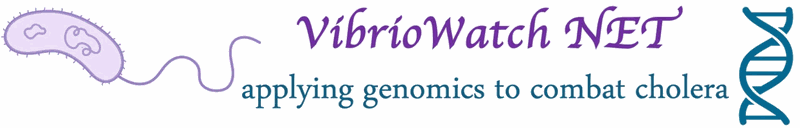
